# How computation rules and record coverage affect a 15-minute quality indicator for intraoperative hypotension: a retrospective cohort study in two perioperative databases

**DOI:** 10.64898/2026.12.11.26370210

**Authors:** Haoyu Du, Chenyu Sun

## Abstract

**Background:** Anesthesia quality measures flag operations with about 15 cumulative minutes of mean arterial pressure (MAP) below 65 mmHg in electronic records. We examined whether plausible computation rules flag the same cases and how often the available readings leave classification indeterminate.

**Methods:** We compared a case-level approximation of the published Multicenter Perioperative Outcomes Group BP-03 specification with a research engine in MOVER (confirmation: 1,690 major abdominopelvic resections; discovery: 730 gastrointestinal cancer resections) and VitalDB (1,363 resections), and post hoc in 49,956 eligible MOVER anesthetics and 3,544 eligible VitalDB cases with arterial channels. Cases were indeterminate when classification depended on time without a valid reading under those rules. After discovery, and before linking hypotension to unpermuted confirmation-cohort outcomes, we registered the primary hypothesis that each additional 10 minutes below 65 mmHg would be associated with postoperative stay above the procedure group’s 75th percentile or in-hospital death in adjusted logistic regression; secondary hypotheses were tested with Holm’s procedure only if the primary hypothesis was confirmed.

**Results:** Overall agreement between the specification approximation and research engine was high (kappa 0.935–0.950). In arterial-line cases, five-minute median aggregation lowered the flagged proportion by 6.3–11.6 percentage points (kappa 0.740–0.835), whereas retaining one reading every 5 minutes lowered it by 0.3–4.4 points (post hoc). Carrying readings forward before combining sources lowered overall flagged proportions by 1.8–2.7 points. The specification approximation left 18%–22% of cohort cases indeterminate. Across the broader pools, differences from the approximation reached 1.8 points in MOVER and 5.8 in VitalDB (post hoc). Adjusted outcome risk among patients who lost the flag after aggregation remained uncertain (post hoc outside the confirmation cohort). Odds ratios per 10 minutes were 1.12 (95% CI 1.06–1.19) for the primary outcome and 1.09 (1.03–1.17) for non-home discharge, both compatible with discovery estimates. Minutes added limited information beyond the ≥15-minute indicator: 1.07 (1.00–1.14), and 1.06 (0.99–1.13) excluding 33 patients included in an earlier analysis.

**Conclusions:** Five-minute median aggregation and the order of combining sources changed classifications mainly in arterial-line cases, though neither shifted the flagged rate in eligible MOVER anesthetics by more than 1.8 percentage points (post hoc). Under the specification approximation, roughly one-fifth of cohort cases were indeterminate yet counted as unflagged. In independent patients from the same database, engine-derived minutes below 65 mmHg were associated with prolonged stay or death; almost all events were prolonged stays. Specifications and reports should state computation rules and indeterminate counts.

**Key Points:** *Question:* How do blood-pressure computation rules and uncovered time affect which operations a 15-minute intraoperative hypotension indicator flags?

*Findings:* Across three cohorts in two databases, five-minute median aggregation and the order of combining pressure sources changed classifications mainly in arterial-line cases; under our BP-03 specification approximation, about a fifth of cohort records were indeterminate yet counted as unflagged; and in a registered analysis of independent patients from the same database, cumulative minutes below 65 mmHg were associated with prolonged stay or in-hospital death (almost all events were prolonged stays).

*Meaning:* Reports comparing hypotension indicator rates across record systems should state the temporal resolution of stored readings, the order of combining sources, the carry-forward limit, and the proportion of indeterminate cases.

## Introduction

Because intraoperative and perioperative hypotension are associated with organ injury,^1,2^ longer hospital stays, and discharge to a care facility,^3,4^ anesthesia quality measures use electronic blood-pressure records to identify operations that cross a duration threshold. The Multicenter Perioperative Outcomes Group (MPOG) measure BP-03 and the ePreop31 measure flag cases with more than 15 cumulative minutes of mean arterial pressure (MAP) below 65 mmHg, although both descriptions indicate 15 minutes or more.^5,6^ The ePreop31 measure is eligible for the US Merit-based Incentive Payment System (MIPS) and risk adjusted for clinician comparisons.^6,7^ A measure of the same name was finalized for MIPS beginning in performance year 2027.^8^

Whether a blood-pressure record crosses that threshold depends on how readings are recorded and processed. Reported hypotension rates vary with threshold definitions,^9^ and public databases record MAP at different intervals.^10^ Downsampling, artifact filtering, intermittent cuff cycling, and oscillometric inaccuracy all affect detection.^11–15^ Although BP-03 defines the analysis window, source rule, carry-forward limit, and threshold, published versions we reviewed omit storage resolution, whether invasive and cuff channels are combined before or after carry-forward, and how to classify cases when time without a valid reading under the rules used could change the flag. A case may therefore go unflagged either because another plausible implementation would have flagged it or because, even with the rules fixed, the available readings cannot rule out a flag. We found no study quantifying both problems under BP-03’s published specification or examining outcomes in patients whose classification changed.

In an unregistered discovery cohort of gastrointestinal cancer resections, cumulative minutes below 65 mmHg were associated with prolonged stay, whereas a 15-minute indicator captured less of that association (post hoc). Before linking hypotension to unpermuted outcomes in a separate confirmation cohort from the same database, we registered three questions: how consistently computation rules classify cases and how often records remain indeterminate across cohorts and databases (Q1, main descriptive question); what outcome risks occur in reclassified patients (Q2, descriptive); and whether the discovery associations hold in independent patients, with the primary confirmatory hypothesis that each additional 10 minutes below 65 mmHg is associated with higher odds of prolonged stay or in-hospital death, as in the discovery cohort (Q3).

## Methods

### Ethics and registration

The Biomedical Ethics Committee of Anhui Medical University reviewed and approved this secondary analysis (No. 81260698). MOVER creation was approved with consent waived by the University of California, Irvine institutional review boards,^16^ and we used MOVER under its data use agreement. VitalDB collection was approved with written consent waived by the Seoul National University Hospital institutional review board (H-1408-101-605); de-identified clinical data came from PhysioNet (version 1.0.0) and blood-pressure tracks from the VitalDB Web API.^17,18^ We followed the STROBE and RECORD guidelines^19,20^ (Supplement S1).

The discovery analysis (730 MOVER patients) followed a locally committed, unregistered protocol (Fig. 1; Supplement S2). We registered two supplementary plans on the Open Science Framework before outcome analysis (osf.io/4dp58; osf.io/dujma) and registered the confirmation protocol (version 3.0; osf.io/u49w2) on October 23, 2026, after discovery, supplementary, and several post hoc results were known (Supplements S3–S5). Before registration, confirmation-cohort exposures were linked to outcomes only in masked code checks that permuted outcomes across patients and deleted outputs unopened, although we had seen aggregate outcome totals for an overlapping pool (1,421 of 1,690 patients) and aggregate time-of-day comparisons that included 33 confirmation-cohort patients (Supplement S6). Analyses added after confirmatory testing are labeled post hoc; none tested registered hypotheses or used unanalyzed outcomes. Supplement S2 lists protocol deviations.

**Figure 1.**
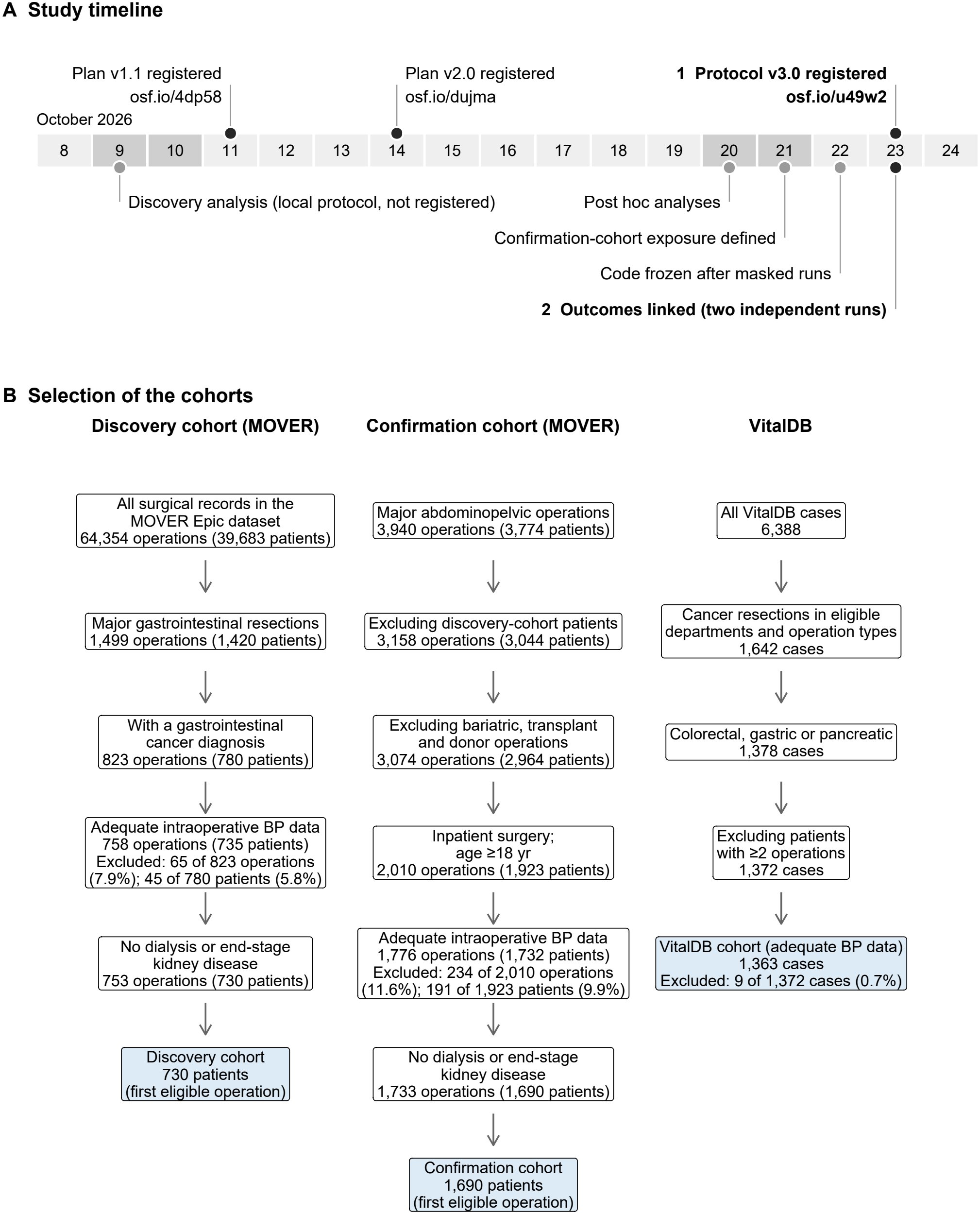
Study timeline and cohort selection. A, Sequence of the unregistered discovery analysis (committed to a local git repository), the two registered supplementary plans (osf.io/4dp58 and osf.io/dujma), interim post hoc analyses, and registration of the present confirmation protocol (osf.io/u49w2) before unpermuted confirmation-cohort outcomes were linked to hypotension measures. Supplement S2 lists repository tags and post hoc work after the confirmatory analysis, including one code correction on October 30–31, 2026, and the masking stress test. B, Selection of all three cohorts, including operations and patients excluded for inadequate blood-pressure data (Supplement S11.10); confirmation-cohort screening started with 3,940 major abdominopelvic operations in 3,774 patients and included 1,690 patients. Abbreviations: BP, blood pressure; MOVER, Medical Informatics Operating Room Vitals and Events Repository.

### Data and cohorts

We studied three cohorts in two de-identified single-center databases: date-shifted Epic records (University of California, Irvine, 2017–2022) in MOVER^16^ and high-resolution vital signs from 6,388 operations in 2016–2017 at Seoul National University Hospital in VitalDB.^17^ The MOVER confirmation cohort, used for Q1–Q3, included adults undergoing major inpatient abdominopelvic resection: gastrointestinal, urological, or gynecological surgery, or cytoreduction with hyperthermic intraperitoneal chemotherapy (HIPEC). We excluded discovery-cohort patients; bariatric, transplant, and donor procedures; operations with fewer than 10 intraoperative blood-pressure readings or under 50% coverage; and dialysis or end-stage kidney disease, retaining each patient’s first eligible operation. For Q1 and Q2, we also analyzed the MOVER discovery cohort (730 adults undergoing major gastrointestinal cancer resection) and our earlier registered VitalDB cohort (1,363 colorectal, gastric, and pancreatic resections). Arterial-line cases had at least 10 valid arterial records. Supplements S7 and S8 give definitions and codes.

### Computation rules and determinability

We compared our discovery research engine with a case-level approximation of published BP-03^5^ (the specification approximation). The research engine summed minutes with MAP below 65 mmHg from operating-room entry to exit in MOVER (anesthesia start to end in VitalDB), excluded values outside 20–200 mmHg, carried each reading forward for up to 15 minutes, and used invasive readings throughout arterial-line cases and cuff readings otherwise.

In the specification approximation, the window began at the first valid reading at or after the later of anesthesia start and operating-room entry and ended at operating-room exit (with recording start and end replacing operating-room times in VitalDB). Because MPOG’s internal phenotypes are restricted to registered users, we approximated its artifact, baseline-pressure, and valid-case rules per operation without attributing minutes to clinicians, and applied the 2020 public definitions post hoc.^21^ The specification approximation took the higher MAP when invasive and cuff values coincided, carried readings forward for up to 5 minutes, and flagged cases exceeding 15 cumulative minutes of hypotension; a sensitivity analysis used at least 15 minutes because the 2020 wording supports both readings.^21^ Neither published version specifies source-combination order relative to carry-forward;^5,21^ as the monitoring-gap wording suggests,^5^ we combined sources first and examined the reverse in sensitivity analysis.

In arterial-line cases, a 2 × 2 × 2 factorial analysis varied the source rule (invasive only vs higher value), carry-forward limit (15 vs 5 minutes), and resolution (full resolution vs five-minute arterial medians at the first window start), keeping other specification approximation rules fixed. The specification approximation was also run with medians at five window starts 1 minute apart.

For each case, H denotes counted minutes below 65 mmHg and U denotes minutes without a valid reading after carry-forward. Cases with H > 15 were flagged regardless of uncovered time, those with H + U ≤ 15 were not flagged regardless (even continuous hypotension during U could not exceed 15 minutes), and all others were indeterminate under the rules used. The interval from H to H + U reflects the processing rules rather than bounding physiological hypotension duration. From exposure data alone, we reported directional reclassification counts, net flagged-proportion differences, and Cohen’s kappa with patient-level bootstrap 95% confidence intervals (CIs; 2,000 resamples).

Post hoc, we examined all eligible adult anesthetics in MOVER and eligible VitalDB cases with an arterial channel, approximating BP-03 exclusions from procedure names. We compared the specification approximation with the research engine and four single-rule variants (source order, 2020 artifact rules, aggregation, or 15-minute carry-forward), resampling patients with all their cases for CIs. In a post hoc masking stress test using exposure data only, as in masking of intensive-care records,^22^ we sampled reconstructed arterial records at the cuff recording times of other MOVER patients and compared 5- and 15-minute arterial-only carry-forward.

### Reclassification and outcome

We examined two reclassification contrasts without P values. Both were prespecified in the confirmation cohort and post hoc in the discovery cohort and VitalDB, where outcomes were already known. The primary contrast compared the research engine (reference) with the specification approximation in all patients; the secondary contrast compared the full-resolution specification approximation (reference) with five-minute median aggregation at the first window start in arterial-line cases. We grouped patients as flagged by both, neither, reference only, or comparison only. For the primary outcome (O1: postoperative stay above the procedure group’s 75th percentile or in-hospital death), we estimated g-computation^23^ standardized risks, averaged over complete cases in each contrast, from logistic models adjusted for core covariates (age, ASA physical status, log case duration, surgical approach, and four procedure groups, with analogous sets in the discovery cohort and VitalDB). We reported standardized risks and 2,000-resample bootstrap CIs (plus post hoc fractional-random-weight intervals^24^) for groups with at least 40 patients and 10 events, along with each flag’s O1 odds ratio (OR) and comparison-to-reference OR ratios.

### Confirmatory hypotheses

Secondary outcomes were non-home discharge among survivors (O2), return to the operating room for a surgical procedure during the index admission (O3), and a composite of death, O2, or O3 (O4). Of four prespecified hypotheses, the primary hypothesis (CH1) tested the OR for O1 per 10 engine-derived minutes below 65 mmHg; CH2 tested whether continuous minutes added information beyond the ≥15-minute indicator on likelihood-ratio testing, and CH3a and CH3b tested the ORs for O2 and O3. If CH1 was confirmed, remaining hypotheses were tested at a familywise α of 0.05 using Holm’s procedure^25^ (chosen by simulation before registration; Supplement S9); every confirmation also required an estimate in the discovery-cohort direction.

Confirmatory O1 models used complete cases and the full covariate set (19 degrees of freedom: age, sex, ASA physical status, eight procedure groups, approach, log case duration, comorbidities, malignancy, and non-elective status; Supplement S7), with Firth regression^26^ if nonconvergent or unstable. For O2–O4, event counts determined the adjustment set before fitting, and hypotheses with fewer than 45 events were removed from the Holm family untested. We assessed compatibility with the confirmation-to-discovery OR ratio and a combined-standard-error CI; a CI including 1 indicated compatibility, not equivalence. Because discovery reference estimates were chosen after seeing the results, those for CH2, O2, and O3 may be inflated (Supplement S3). Secondary analyses fitted splines, compared each indicator with linear minutes by the Akaike information criterion (AIC), excluded the 33 patients included in an earlier analysis, and calculated E-values^27^ (Supplement S10).

### Software and code checks

Analyses were conducted locally in R 4.6.1 (Supplement S2). After the confirmatory analysis, testing the frozen code on synthetic cases against independent implementations of the written specification identified an error in the five-minute median branch; correcting it and rerunning affected analyses left outcome results unchanged (Supplement S2.8). Frozen-code outputs were also verified against rule-derived expected values on synthetic cases, including three additional synthetic cases calculated manually by the first author (Supplement S2.8).

## Results

Of 1,690 confirmation-cohort patients, 534 (31.6%) had an arterial line (Fig. 1; Table 1). Prolonged stay or in-hospital death (O1) occurred in 423 patients (25.0%, including fewer than 11 in-hospital deaths), return to the operating room (O3) in 30 (1.8%), and the composite outcome (O4) in 97 (5.7%). Among survivors, non-home discharge (O2) occurred in 73 (4.3%).

**Table 1.** Characteristics of the three cohorts.

| **Characteristic** | **Confirmation cohort (MOVER)** | **Discovery cohort (MOVER)** | **VitalDB** |
|---|---|---|---|
| Patients, n | 1,690 | 730 | 1,363 |
| Age, yr | 60 (47–69) | 64 (55–73) | 64 (56–71) |
| **Sex** |  |  |  |
| Female | 1,070 (63.3) | 321 (44.0) | 562 (41.2) |
| Male | 620 (36.7) | 409 (56.0) | 801 (58.8) |
| **ASA physical status** |  |  |  |
| 1–2 | 591 (35.0) | 114 (15.6) | 1,262 (92.6) |
| 3 | 1,051 (62.2) | 599 (82.1) | 86 (6.3) |
| 4–5 | 48 (2.8) | 17 (2.3) | 2 (0.1) |
| Missing | 0 (0.0) | 0 (0.0) | 13 (1.0) |
| **Procedure group** |  |  |  |
| Gastrointestinal | 577 (34.1) | 730 (100.0) | 1,363 (100.0) |
| Colorectal (part of gastrointestinal) | 413 (24.4) | 429 (58.8) | 668 (49.0) |
| Urological | 477 (28.2) | — | — |
| Hysterectomy | 413 (24.4) | — | — |
| Exenteration, cytoreduction, or HIPEC | 223 (13.2) | — | — |
| Minimally invasive approach | 933 (55.2) | 524 (71.8) | 762 (55.9) |
| Case duration, min | 289 (222–405) | 343 (247–495) | 245 (175–305) |
| Arterial line | 534 (31.6) | 320 (43.8) | 745 (54.7) |
| Cumulative minutes with MAP <65 mmHg (engine) | 7 (0–21) | 9 (2–27) | 10 (3–22) |
| More than 15 minutes with MAP <65 mmHg (engine) | 516 (30.5) | 271 (37.1) | 490 (36.0) |
| Hypertension | 274 (16.2) | 138 (18.9) | 486 (35.7) |
| Diabetes | 143 (8.5) | 75 (10.3) | 186 (13.6) |
| Chronic kidney disease | 59 (3.5) | 17 (2.3) | — |
| Anemia | 228 (13.5) | 113 (15.5) | — |
| Malignancy | 830 (49.1) | 730 (100.0) | — |
| Non-elective operation | 48 (2.8) | — | 81 (5.9) |
| **Outcomes** |  |  |  |
| Prolonged stay or in-hospital death (O1) | 423 (25.0) | 183 (25.1) | 345 (25.3) |
| Non-home discharge among survivors (O2) | 73 (4.3) | 64 (8.8) | — |
| Return to the operating room (O3) | 30 (1.8) | — | — |
| Composite of death, O2, or O3 (O4) | 97 (5.7) | — | — |
| Postoperative length of stay among survivors, days (post hoc) | 2.9 (1.8–4.9) | 4.1 (2.7–7.7) | 6.4 (4.6–8.4) |
| In-hospital deaths | <11 | <11 | 8 (0.6) |

Values are n (%) or median (interquartile range); denominators are all cohort patients, including those with missing values, except O2 (survivors). A dash (—) means not available, not shown, or inapplicable. The MOVER confirmation cohort was the registered population (osf.io/u49w2), the MOVER discovery cohort included 730 patients from the unregistered local protocol, and VitalDB cases came from the primary population of plan v1.1 (osf.io/4dp58; 1,326 had complete covariates: 13 lacked ASA physical status and 24 others the laboratory values defining chronic kidney disease or anemia). Supplement S8 details the procedure groups. Case duration was operating-room time in MOVER (anesthesia time when missing) and anesthesia time in VitalDB. Arterial-line cases had at least 10 valid arterial records, and cumulative minutes with MAP <65 mmHg were counted by the research engine. Hypertension and diabetes came from MOVER diagnoses and VitalDB preoperative fields; MOVER comorbidities without a diagnosis record were coded absent, and laboratory-defined chronic kidney disease and anemia in VitalDB are not shown. Malignancy and non-elective status follow the confirmation-cohort definitions (Supplement S7). All discovery-cohort patients had gastrointestinal cancer by selection; their non-elective status is not shown because emergency department records were extracted for the confirmation cohort only. In VitalDB, non-elective status is the recorded emergency-operation flag, and malignancy is not available. Outcome totals follow the confirmation-cohort definitions in Methods where available; the discovery cohort and VitalDB used their own protocols. The discovery cohort did not use the confirmation definitions for O3 and O4, and its reference estimates for O2–O4 came from post hoc analogues (Supplement S7). Postoperative length of stay (added post hoc) is reported among patients discharged alive. MOVER counts of 1 to 10 that describe outcomes or patient characteristics are shown as <11; counts of indicator classifications and cohort-flow counts are exact. Abbreviations: ASA, American Society of Anesthesiologists; HIPEC, hyperthermic intraperitoneal chemotherapy; MAP, mean arterial pressure; MOVER, Medical Informatics Operating Room Vitals and Events Repository.

### Rule agreement and determinability

Across all three cohorts, the specification approximation and research engine agreed closely (kappa 0.935–0.950; 0.941–0.962 at ≥15 minutes; Table 2; implementations in Table 3); in the confirmation cohort, the specification approximation flagged 1.7 percentage points fewer cases (95% CI 0.9–2.4). Within the specification approximation, carrying each source forward before selecting the higher value lowered the flagged proportion by 2.7 points across the confirmation cohort (1.8–2.7 across cohorts) and by 8.4 points among its arterial-line cases.

**Table 2.** Agreement and determinability of the 15-minute indicator across computation rules (exposure data only).

|  | **Confirmation cohort (MOVER, n = 1,690)** | **Discovery cohort (MOVER, n = 730)** | **VitalDB (n = 1,363)** |
|---|---|---|---|
| **Engine vs specification (>15 min), all cases** |  |  |  |
| Flagged, engine / specification, n | 516 / 488 | 271 / 265 | 490 / 475 |
| Flagged → not / not → flagged, n | 37 / 9 | 12 / 6 | 23 / 8 |
| Net difference, percentage points (95% CI) | −1.7 (−2.4 to −0.9) | −0.8 (−1.9 to 0.3) | −1.1 (−1.9 to −0.3) |
| Kappa (95% CI) | 0.935 (0.915 to 0.952) | 0.947 (0.923 to 0.970) | 0.950 (0.933 to 0.968) |
| ≥15 min (sensitivity analysis): net difference (95% CI); kappa (95% CI) | −1.5 (−2.2 to −0.8); 0.941 (0.923 to 0.958) | −1.0 (−2.1 to 0.1); 0.951 (0.926 to 0.974) | −0.1 (−0.8 to 0.5); 0.962 (0.947 to 0.977) |
| 2020 public rules (post hoc): net difference (95% CI); kappa (95% CI) | −2.3 (−3.3 to −1.5); 0.916 (0.894 to 0.937) | −2.2 (−3.6 to −0.7); 0.911 (0.879 to 0.941) | −0.6 (−1.4 to 0.2); 0.946 (0.927 to 0.963) |
| Engine vs specification with the other order (carry forward, then higher value): net difference (95% CI) | −4.3 (−5.4 to −3.3) | −2.9 (−4.4 to −1.4) | −2.9 (−4.0 to −1.9) |
| Other order (carry forward, then higher value) minus sources combined first, percentage points (95% CI), all / arterial line | −2.7 (−3.4 to −2.0) / −8.4 (−11.0 to −6.2) | −2.1 (−3.2 to −1.1) / −4.7 (−7.2 to −2.5) | −1.8 (−2.5 to −1.1) / −3.2 (−4.4 to −2.0) |
| **Five-minute median aggregation, arterial-line cases** | n = 534 | n = 320 | n = 745 |
| Flagged, full resolution → aggregation, % | 46.4 → 34.8 | 56.6 → 46.3 | 39.3 → 33.0 |
| Flagged → not / not → flagged, n | 65 / 3 | 33 / 0 | 52 / 5 |
| Net difference, first window start (95% CI) | −11.6 (−14.6 to −9.0) | −10.3 (−13.8 to −6.9) | −6.3 (−8.2 to −4.4) |
| Range over five window starts | −12.4 to −10.9 | −10.6 to −10.3 | −6.7 to −5.5 |
| Kappa, first window start (95% CI) | 0.740 (0.683 to 0.793) | 0.796 (0.729 to 0.863) | 0.835 (0.797 to 0.872) |
| **Time without a valid reading: indeterminate at the >15-minute limit, %** |  |  |  |
| Engine, all / arterial line | 29.7 / 51.5 | 29.2 / 42.5 | 49.8 / 51.7 |
| Specification, all / arterial line / other | 19.1 / 7.7 / 24.3 | 18.4 / 8.1 / 26.3 | 22.2 / 17.4 / 27.8 |
| Flagged proportion under the specification, indeterminate cases counted as not flagged – as flagged, % | 28.9–47.9 | 36.3–54.7 | 34.8–57.0 |
|  | **Confirmation cohort (MOVER, n = 1,690)** | **Discovery cohort (MOVER, n = 730)** | **VitalDB (n = 1,363)** |
| **Monitoring modality: flagged under the specification, %** |  |  |  |
| Arterial line / other | 46.4 / 20.8 | 56.6 / 20.5 | 39.3 / 29.4 |

In the table, “engine” and “specification” denote the research engine and the specification approximation. The specification approximation operationalizes the published MPOG BP-03 rules at the case level: it selects the higher of two sources, carries readings forward for up to 5 minutes, and flags cases with more than 15 minutes below the threshold; in MOVER, its window opens at the first valid reading at or after the later of anesthesia start and operating-room entry. The research engine uses one source throughout the case, a 15-minute carry-forward limit, and the operating-room window in MOVER. In VitalDB, windows use anesthesia and recording times, the full-resolution series consists of per-minute medians (Supplement S11.2), and consecutive identical cuff values were merged during extraction. Cases are indeterminate when H ≤ 15 < H + U, where H denotes minutes with MAP below 65 mmHg and U denotes uncovered minutes under the rules used. Confidence intervals come from 2,000 patient-level bootstrap resamples; those for kappa and for the source-order difference were added after the confirmatory analysis (post hoc; Supplement S2). Full results appear in Supplement S11. Differences and ranges are in percentage points (comparison minus reference); → marks the change from the reference to the comparison rule; “other” denotes cases without an arterial line. The 2020 public rules (post hoc) apply the baseline exclusion of the 2020 public version of BP-03<sup>21</sup> (MOVER only) and its artifact rule to the specification side (Supplement S11.4). Abbreviations: CI, confidence interval; MAP, mean arterial pressure; MOVER, Medical Informatics Operating Room Vitals and Events Repository; MPOG, Multicenter Perioperative Outcomes Group.

**Table 3.** Implementations of the 15-minute indicator compared in this study.

| **Implementation** | **Window** | **Sources and order of combining** | **Carry-forward limit, min** | **Arterial series** | **Where reported** |
|---|---|---|---|---|---|
| Specification approximation (reference) | From the first valid reading at or after the later of anesthesia start and operating-room entry, to operating-room exit (else anesthesia end) | Higher MAP when invasive and cuff readings fall in the same minute; sources combined before carry-forward | 5 | Full resolution | All comparisons |
| Research engine | Operating-room entry to exit (anesthesia start to end if either is missing) | Invasive readings throughout arterial-line cases; cuff readings otherwise | 15 | Full resolution | Table 2; primary reclassification contrast; outcome analyses |
| Other source order | As reference | Each source carried forward first, then the higher MAP | 5 | Full resolution | Table 2; case pools (post hoc) |
| 2020 public rules (post hoc) | As reference | As reference | 5 | Full resolution | Table 2; case pools (artifact rule only) |
| Five-minute arterial medians | As reference | As reference | 5 | Medians of 5-minute windows from the first window start (four later starts in sensitivity analysis) | Table 2; secondary reclassification contrast; case pools (post hoc) |
| 15-minute carry-forward (post hoc) | As reference | As reference | 15 | Full resolution | Case pools |
| Factorial combinations (arterial-line cases) | As reference | Research-engine source rule or higher MAP | 5 or 15 | Full resolution or five-minute medians | Results; Supplement S11 |
| One reading every 5 minutes (post hoc) | As reference | As reference | 5 | Arterial value of the first minute of each 5-minute window | Results; Supplement S11.3 |

All implementations count minutes with MAP <65 mmHg per case and flag cases with more than 15 cumulative minutes (at least 15 minutes in sensitivity analyses). For each case, H denotes counted minutes below 65 mmHg and U minutes without a valid reading after carry-forward; cases are flagged regardless of uncovered time when H > 15, not flagged regardless of uncovered time when H + U ≤ 15, and indeterminate otherwise. Arterial-line cases had at least 10 valid invasive readings in the research-engine window. Readings with MAP outside 20–200 mmHg were excluded with the artifact rules of the discovery engine (Supplement S7), except under the 2020 public rules (systolic and diastolic pressures at least 5 mmHg apart and MAP ≥10 mmHg, without an upper limit; in MOVER, cases with a highest preoperative MAP <65 mmHg within 24 hours before operating-room entry were also excluded; the 5-mmHg rule could not be applied in VitalDB). For the specification approximation and its variants, MOVER reading times were rounded down to the minute, with one median per source and minute. Five-minute medians required at least 240 seconds of invasive observation in the window; each minute took the higher of the cuff value and the covering median, and medians were not carried forward. In the factorial combinations, the research-engine source rule was applied within the specification window, and arterial-line cases with five-minute medians used the medians alone. In VitalDB, anesthesia start and end replace operating-room times for the research engine, and recording start and end replace them for the specification window; the full-resolution series consists of per-minute medians, and consecutive identical cuff values were merged during extraction. BP-03 attributes minutes to clinicians; all implementations here count them per case. Abbreviations: MAP, mean arterial pressure; MOVER, Medical Informatics Operating Room Vitals and Events Repository.

In the arterial-line factorial analysis, five-minute median aggregation changed the flagged proportion by 6.3–14.6 points across rule combinations, versus at most 3.4 points for the source rule and 1.5 points for the carry-forward limit. In arterial-line cases, agreement between aggregated and full-resolution classifications (kappa 0.695–0.835) was lower than between the specification approximation and research engine (0.910 and 0.917 in MOVER). At the first window start, aggregation lowered the arterial-line flagged proportion by 11.6 (95% CI 9.0–14.6), 10.3, and 6.3 points in the confirmation, discovery, and VitalDB cohorts (5.9 points under an earlier post hoc rule set in the same 320 discovery-cohort cases; Supplement S11.1), or 3.4–4.5 points across all cohort cases (Supplement S11). In post hoc analyses, 48 (73.8%) of the 65 confirmation-cohort arterial-line cases losing the flag after aggregation became indeterminate because aggregated records could not exclude >15 cumulative minutes below 65 mmHg. In those analyses, retaining one reading every 5 minutes reduced arterial-line flagging less than median aggregation (0.3–4.4 points; Supplement S11), and 82%–89% of full-resolution minutes below 65 mmHg lost to aggregation fell in valid windows with medians ≥65 mmHg.

Under the specification approximation (Fig. 2A), 28.9% of confirmation-cohort cases were flagged, 52.1% were not flagged regardless of uncovered time, and 19.1% were indeterminate; indeterminate proportions were 18.4% in the discovery cohort and 22.2% in VitalDB. Most indeterminate cases were cuff-monitored, yet 17%–21% of cases across cohorts were indeterminate under the specification approximation even with ≥90% coverage under research-engine rules (post hoc; Supplement S11.9).

**Figure 2.**
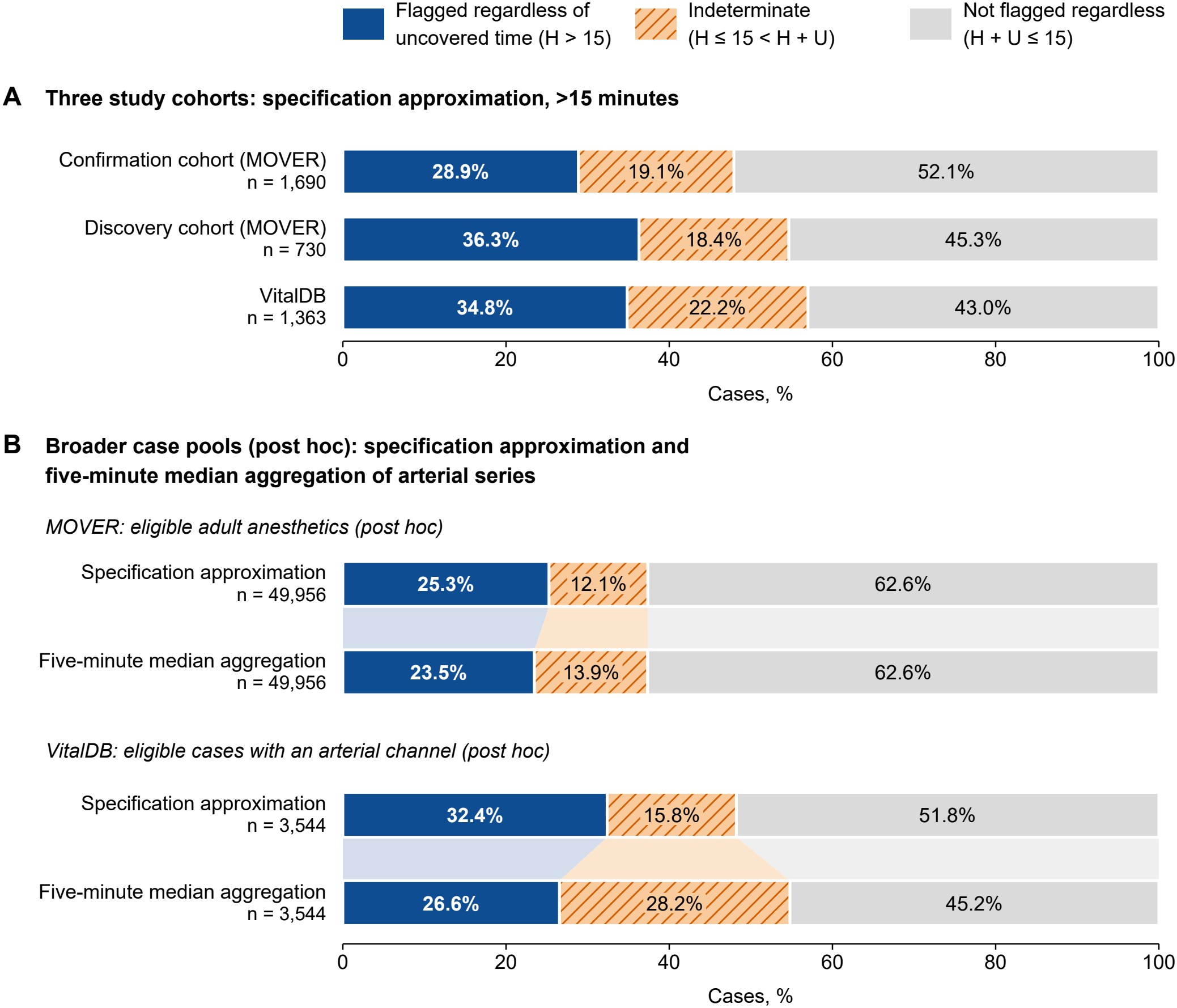
Case classification under the specification approximation. H denotes counted minutes with mean arterial pressure (MAP) below 65 mmHg, and U denotes minutes without a valid reading under the rules used. Cases are flagged regardless of uncovered time when H > 15, indeterminate when H ≤ 15 < H + U, and not flagged regardless of uncovered time when H + U ≤ 15. Both indeterminate cases and cases that could not exceed the threshold count as not flagged (passing). A, The three study cohorts. B, Broader post hoc case pools (49,956 eligible adult anesthetics in MOVER and 3,544 eligible VitalDB cases with an arterial channel), shown with and without five-minute median aggregation of arterial series; shaded bands connect the two bars of each pool. Because populations differ across panels and databases, bars do not compare quality of care. Supplement S11 gives the full factorial results. Percentages may not sum to 100 because of rounding. Abbreviation: MOVER, Medical Informatics Operating Room Vitals and Events Repository.

Binary scoring counts indeterminate cases as unflagged. Post hoc, in indeterminate confirmation-cohort cases, counted time below 65 mmHg fell a median of 7 minutes short of 15 minutes (≤5 minutes in 39%), so reaching that limit would have required MAP below 65 mmHg for a median of about one-third of uncovered time (about half in the discovery cohort and VitalDB). In 51% of indeterminate confirmation-cohort cases, the longest reading interval was >5–10 minutes, below the gap threshold in our approximation of MPOG’s BP-02 measure (>10 minutes;^21^ Supplement S11). In VitalDB, where the window closed when recording stopped, 49% of indeterminate cases had uncovered time only after the last reading, and merging consecutive identical cuff values during extraction may have added uncovered time (Supplement S7).

During screening for blood-pressure eligibility, 172 of 2,010 confirmation-cohort operations (8.6%) and 57 of 823 discovery-cohort operations (6.9%) lacked a definable specification window and were excluded for inadequate data. Including the other excluded operations with a definable window would have raised indeterminate proportions by 1.5 and 0.6 points (post hoc; Supplement S11.10). With the specification window and 15-minute carry-forward fixed, 44.2% of confirmation-cohort arterial-line cases were indeterminate using invasive readings only, versus 1.1% using the higher value.

In the masking stress test (post hoc), with 5-minute carry-forward, 1.3% (95% CI 0.8%–1.8%), 0.8% (0.1%–1.9%), and 1.9% (1.3%–2.6%) of masked replicates of reference-flagged arterial records were classified as not flagged regardless in the confirmation, discovery, and VitalDB cohorts (127, 88, and 225 patients). Extending carry-forward to 15 minutes, which by construction can only resolve indeterminate classifications, changed the indeterminate proportion by −12.4, −12.8, and −14.7 percentage points among all eligible records and classification as not flagged regardless among masked replicates of reference-flagged records by 2.0, 1.0, and 2.8 points (paired 95% CIs, Supplement S11).

Post hoc, in broader case pools (exposure data only), the specification approximation flagged 25.3% of 49,956 eligible MOVER anesthetics and 32.4% of 3,544 eligible VitalDB cases with an arterial channel, leaving 12.1% and 15.8% indeterminate, respectively. Relative to the specification approximation, the other five implementations changed the flagged proportion by −1.8 to +1.0 points in MOVER and −5.8 to +1.8 in VitalDB. In VitalDB, aggregation (−5.8 points; 95% CI −6.7 to −5.0) also raised the indeterminate proportion from 15.8% to 28.2% (Fig. 2B). Extending carry-forward from 5 to 15 minutes shifted flagging by under 1 point while lowering indeterminate proportions from 12.1% to 2.1% in MOVER and 15.8% to 0.6% in VitalDB.

### Outcome risk in reclassified patients

In the primary contrast (prespecified in the confirmation cohort; post hoc in the discovery and VitalDB cohorts; Fig. 3; Supplement S12), the research engine and specification approximation disagreed in 46, 18, and 31 patients in the confirmation, discovery, and VitalDB cohorts, mostly near the threshold; neither discordant group met criteria for reporting standardized risk. In the confirmation cohort, standardized O1 risk was 30.6% when flagged by both rules and 22.4% when flagged by neither. Adjusted ORs for O1 with the research-engine flag were 1.54 (1.18–2.01), 0.95 (0.63–1.45), and 1.13 (0.84–1.50) in the confirmation, discovery, and VitalDB cohorts.

**Figure 3.**
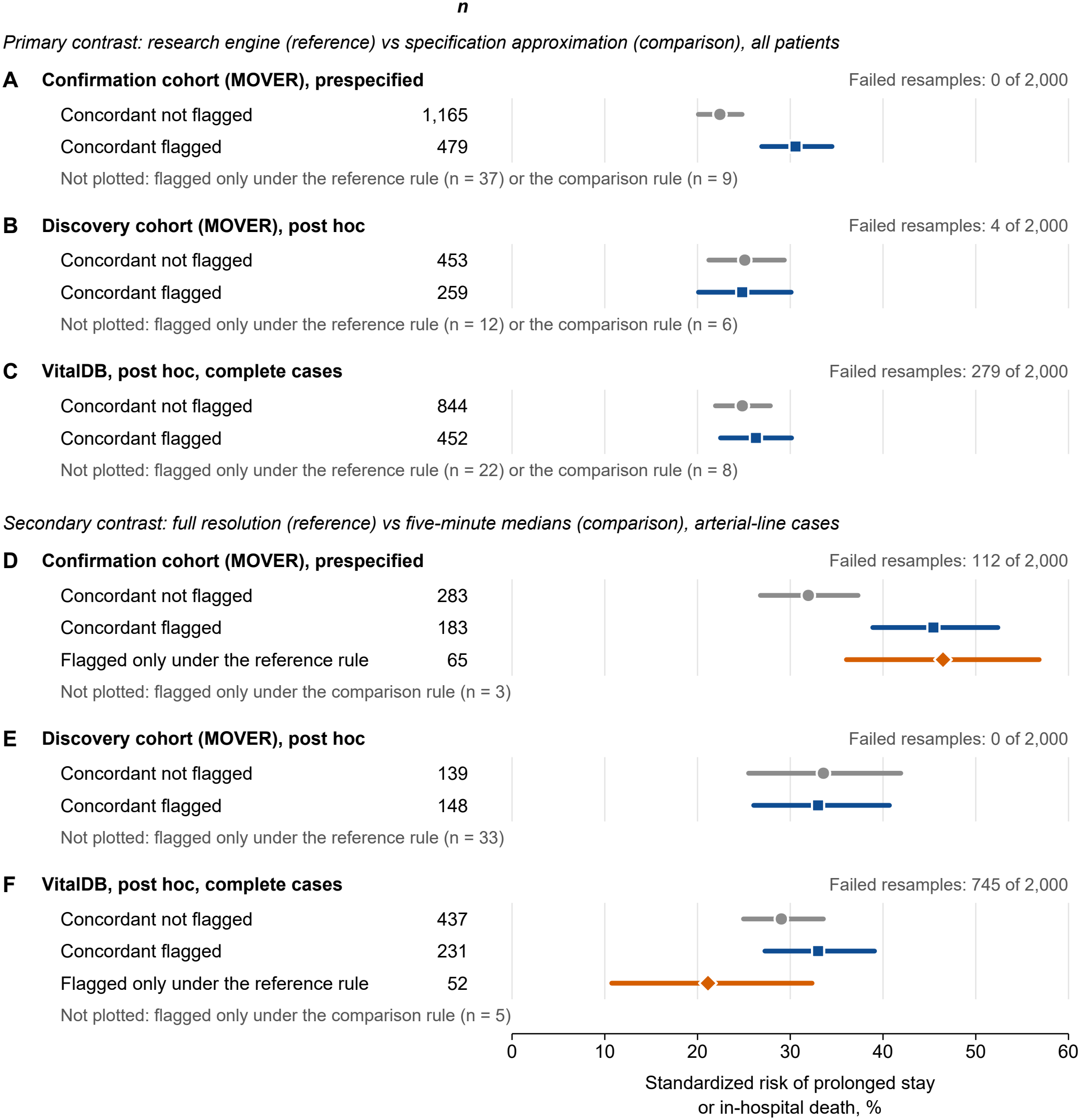
Covariate-standardized risk of prolonged stay or in-hospital death by reclassification group. A–C, Primary contrast in all patients (reference: research engine; comparison: specification approximation). D–F, Secondary contrast in arterial-line cases (reference: full-resolution specification approximation; comparison: five-minute median aggregation at the first window start). Contrasts were prespecified in the confirmation cohort (A, D) and post hoc in the discovery cohort (B, E) and VitalDB (C, F). Standardized risks, with patient counts, are plotted only for groups with at least 40 patients and 10 events; non-empty groups below this threshold are listed with their sizes beneath each panel. Groups flagged by neither rule include indeterminate cases whose records do not rule out more than 15 minutes below 65 mmHg under the rules used. Risks were estimated by g-computation adjusted for the core covariate set in the confirmation cohort; age, ASA physical status, log case duration, and approach in the discovery cohort; and age, ASA physical status, procedure group, approach, and log case duration among VitalDB complete cases. These included 1,326 of 1,363 in C (leaving 22 reference-only cases vs 23 in Table 2) and 725 of 745 in F (Supplement S7). Markers show standardized risks and horizontal bars their 95% confidence intervals (CIs) from 2,000 bootstrap resamples conditional on the observed covariate distribution; failed resamples are excluded and their counts noted on each panel. Supplement S12 reports each rule’s odds ratio, crude risks, and fractional-random-weight intervals. Abbreviations: ASA, American Society of Anesthesiologists; MOVER, Medical Informatics Operating Room Vitals and Events Repository.

In the secondary contrast, arterial-line patients who lost the flag after aggregation had medians of 17 to 21 minutes below 65 mmHg at full resolution across cohorts. In the confirmation cohort, standardized O1 risk for the flag-loss group (65 patients) was 46.5% (36.1%–56.8%; crude risk 50.8%, 33 of 65 patients), closer to that of the group flagged by both rules (45.4%) than by neither (31.9%). In VitalDB, standardized O1 risk for the flag-loss group (52 patients) was 21.1% (10.8%–32.4%), below that of the groups flagged by both rules (33.0%) and by neither (29.0%). The 33 discovery-cohort patients were too few for estimation. Comparison-to-reference OR ratios (aggregated vs full-resolution flags) were 0.83, 1.18, and 1.21 in the confirmation, discovery, and VitalDB cohorts (all CIs included 1). Of 2,000 VitalDB resamples, 745 failed for risks and 753 for ORs; post hoc fractional-random-weight resampling or combining ASA physical status 3–5 shifted risk interval limits by at most 0.9 points (Supplement S12).

### Confirmatory outcome associations

In the confirmation cohort, each additional 10 minutes below 65 mmHg was associated with higher adjusted odds of O1 (OR 1.12, 95% CI 1.06–1.19; P < 0.001), confirming CH1 (Supplement S10.2). Under Holm’s procedure (unadjusted P thresholds: 0.025 for CH3a, 0.05 for CH2), both hypotheses were confirmed; had CH3b remained in the Holm family, CH2 would not have met its threshold (0.025). Cumulative hypotension was associated with non-home discharge (O2, CH3a: OR 1.09, 1.03–1.17; P = 0.006), and continuous minutes added modest information beyond the ≥15-minute indicator for O1 (CH2: OR 1.07 per 10 minutes, 1.00–1.14; likelihood-ratio P = 0.036). Excluding the 33 patients included in an earlier analysis gave an OR of 1.06 (0.99–1.13; P = 0.071; threshold 0.05). Return to the operating room (O3, CH3b) was not tested because only 30 events occurred (<45); exploratory Firth (O3) and secondary (O4) ORs were 1.03 (0.92–1.11) and 1.06 (1.00–1.12).

Confirmation-to-discovery OR ratios ranged from 0.92 to 1.02, with all CIs including 1 (CH1: 1.02, 0.94–1.10; Supplement S10). For O1, post hoc discovery comparisons favored linear minutes over the ≥15-minute indicator (ΔAIC 10.6), whereas the confirmation cohort showed little difference in fit (ΔAIC 0.1; 2.7 for the >15-minute indicator; Supplement S10). Post hoc unadjusted ORs were larger (CH1: 1.23, 1.17–1.29; Supplement S10).

## Discussion

Aggregating arterial-line readings into five-minute medians and changing the order of combining invasive and cuff sources altered which operations a 15-minute hypotension indicator flagged; the shift varied across databases. Under our approximation of the BP-03 specification, roughly a fifth of cohort cases were counted as unflagged even though their records could not rule out crossing the threshold. Adjusted outcome risk among patients losing the flag after aggregation differed across databases and remained uncertain. In independent patients from the same database, cumulative minutes below 65 mmHg remained associated with prolonged stay or in-hospital death (almost entirely prolonged stays) and non-home discharge, consistent with earlier studies^3,4^ and our discovery cohort.

Our study separates reclassification across unspecified rules from indeterminacy due to uncovered time, extending earlier work on electronic perioperative temperature reporting.^28^ BP-03 states neither storage resolution nor source-combination order. In post hoc analyses, retaining one reading every 5 minutes reproduced less than half the reduction from median aggregation, because aggregation acted mainly by blunting low readings in windows with normotensive medians rather than through sparser sampling. Pasma et al. similarly found that artifact processing, including moving-median filters, changed hypotension incidence substantially but its association with myocardial injury relatively little.^12^ Five-minute medians likewise barely changed associations per 10 minutes in earlier discovery and VitalDB analyses (Supplement S4), despite reclassifying cases.

Because median aggregation and source-combination order act mainly on arterial-line recordings, how much they shift hospital or database rates depends on arterial-line use. Across eligible MOVER anesthetics, each implementation differed from the specification approximation by at most 1.8 percentage points (post hoc), less than the 2–5 points separating scoring bands in a regional pay-for-performance program,^29^ though BP-03 attributes failures to clinicians, not cases. Five-minute arterial medians lowered flagging by 1.8 points in that pool versus 3.4–4.5 across all cohort cases and 6.3–11.6 among arterial-line cases; centers or services with frequent arterial monitoring may therefore face larger shifts when preprocessing differs. Although MPOG requires machine-captured minute-by-minute vital signs,^30^ one public database distributes them as five-minute medians,^31^ and whether other reporting pipelines do so is unknown. Source rules also differ across measures: when readings coincide, ePreop31 prioritizes invasive values whereas BP-03 takes the higher value.^5,6,21^

In the broader pools, 15-minute carry-forward resolved most indeterminate classifications while barely changing flagged proportions (post hoc), because it assumes prior readings persist longer without adding measurements. The range from H to H + U can err in both directions: uncovered minutes count as possibly below 65 mmHg, even between normal readings, while carry-forward can undercount or overcount hypotensive minutes. In the VitalDB pool, aggregation lowered the flagged proportion while raising the indeterminate proportion (post hoc). Neither US specification reports indeterminate cases separately, although gaps can conceal hypotension;^13,32^ an outpatient blood-pressure measure instead counts patients without a recorded value as uncontrolled.^33^ Our estimates also exclude operations below minimum recording requirements, most of which lacked a computable indicator in both MOVER cohorts.

Whether arterial-line patients who lose the flag after aggregation have higher outcome risk remains unresolved. Their overall standardized O1 risk resembled that of persistently flagged patients in the confirmation cohort but fell below that of both concordant groups in VitalDB; intervals were wide, with no heterogeneity test. Only the confirmation cohort showed a clear adjusted association between the binary engine flag and O1, whereas estimates per 10 minutes were similar in both MOVER cohorts and somewhat smaller in VitalDB (Supplement S4). Untested explanations include chance, procedure mix, duration, and residual artifacts. Gastrointestinal operations made up 34.1% of confirmation cases and all discovery cases; pancreatic resections accounted for 49% of specification-flagged and 12% of unflagged discovery cases (post hoc; Supplement S11.9). Monitoring and coverage may also differ across MOVER services. VitalDB differed in population, recording methods, and possibly discharge practices; ASA physical status 3–5 was most common in the discovery cohort, where the flag’s association was weakest, and least common in VitalDB, so ASA physical status alone offers no simple explanation.

Continuous minutes added limited information beyond the flag: CH2 OR was 1.07 (1.00–1.14). This does not establish that minutes are superior; studies can report binary and continuous measures, as in a recent three-cohort analysis.^34^ A low-MAP trajectory was also associated with prolonged stay in these databases, with borderline evidence in VitalDB.^35^ Our observational findings do not imply that avoiding >15 minutes below 65 mmHg shortens stay; trials of blood-pressure targets have had mixed results.^36,37^ Comparing clinicians requires an indicator with adequate provider-level reliability and case-mix adjustment,^7,38,39^ which our case-level study did not assess.

Without MPOG’s production code or internal phenotypes, we approximated public BP-03 rules. We could not verify low readings against waveforms or validate procedure and diagnosis codes against charts. Acute kidney injury was not a confirmatory outcome given sparse baseline creatinine data (Supplements S3, S5, and S8), and other organ-injury outcomes such as myocardial injury were not examined. Both MOVER cohorts came from the same institution. Nearly all confirmation-cohort procedures were elective, whereas BP-03 includes emergencies; 48 of 1,690 were non-elective by a derived definition (Supplement S6). Discovery and post hoc findings were known when we registered version 3.0 and may have influenced its hypotheses and thresholds. Residual confounding remains possible (E-values for the OR per 10 minutes: 1.31 [CI limit, 1.21] for O1 and 1.41 [1.19] for O2). Primary adjusted models included case duration, which may lie on the causal pathway, and length of stay also depends on local discharge practice.

Because record completeness depends on the intended analytic rule,^40^ quality-measure developers should specify storage resolution, source-combination order, carry-forward limits, and handling of noncomputable cases. Reports using a binary indicator should give three counts with a common denominator: flagged regardless of uncovered time, not flagged regardless of uncovered time, and indeterminate (Supplement S11.7). Specifications could also include synthetic test cases; although tests and code can share a misreading of the rules, synthetic testing uncovered one defect in our five-minute median branch (Supplement S2.8). Future work should examine how clinical reporting systems store and edit readings and compare classifications with MPOG’s implementation.

## Supporting information

Supplemental Digital Content

## Acknowledgments

Haoyu Du conceived and directed the study, oversaw the analyses, and wrote the manuscript. Chenyu Sun contributed to study conception and methodology, supervised the work, and critically reviewed the manuscript.

## Declarations

### Data availability

MOVER is available from the University of California, Irvine to researchers who sign its data use agreement (https://doi.org/10.24432/C5VS5G).^16^ VitalDB clinical data are available from PhysioNet^18^ and blood-pressure tracks from the VitalDB Web API^17^ under their published terms. We did not link either database to other data, attempt re-identification, or redistribute either database. The registered protocols are public at osf.io/4dp58, osf.io/dujma, and osf.io/u49w2; the version 3.0 registration includes the frozen analysis code. All analysis code, synthetic test cases, and the deviation log are publicly available at https://github.com/DocDu-1101/ioh-indicator-computation and archived at https://doi.org/10.5281/zenodo.25007104.

### Declaration of generative AI and AI-assisted technologies

The authors conceived, designed, and directed the study, conducted and verified the analyses, and wrote the manuscript, using generative AI solely as assistive tools under author oversight: Claude and Claude Code (Anthropic) assisted with most analysis and plotting scripts for the tables and figures, and Claude, ChatGPT (OpenAI), and Gemini (Google) assisted with language editing and pre-submission review. No study data or cited references were AI-generated, and the authors take full responsibility for the manuscript.

## Supplementary Digital Content

S1: STROBE and RECORD checklists

S2: Study history, registration, and integrity

S3: Discovery cohort

S4: Earlier registered analyses (plans v1.1 and v2.0)

S5: Post hoc analyses after the registered plans

S6: Earlier outcome information and patient overlap

S7: Definitions by cohort

S8: Codes, procedure names, data checks, and detailed procedure groups

S9: Power simulation for the confirmatory hypotheses

S10: Confirmatory hypotheses: full results

S11: Published-specification recomputation: full results

S12: Reclassification and outcome: full results

Supplementary File 2 (online archive) contains the full deviation log, verbatim historical text, and internal reports. Section A12 reproduces the subsections moved from S1–S12.

