## Supplemental Digital Content for "How computation rules and record coverage affect a 15-minute quality indicator for intraoperative hypotension: a retrospective cohort study in two perioperative databases"

### Supplementary Digital Content

Supplementary Digital Content accompanying "How computation rules and record coverage affect a 15-minute quality indicator for intraoperative hypotension: a retrospective cohort study in two perioperative databases." Sections S1–S12 are numbered in the order first cited in the main text. Subsections of secondary detail moved to Supplementary File 2 (section A12) retain their heading and number here with a concise summary and cross-reference. Text reproduced verbatim from registered or earlier documents keeps its original wording and spelling. MOVER counts of patients or events from 1 to 10 that describe outcomes or patient characteristics are shown as <11. To prevent back-calculation of such counts from other published numbers, zeros are also shown as <11 where needed, and any count, percentage or standardized difference from which a masked count could be derived is shown as "masked". For the same reason, survivor counts are given as ranges (for example 1,680–1,689), and smaller categories are combined in Tables S11.9h, S11.9i and S11.10i. Counts of indicator classifications, counts in the cohort flow (Fig. 1 of the main text) and VitalDB counts are exact. Supplementary File 2 (online archive) contains the complete deviation log, verbatim historical reports, and technical records.

#### Guide to the Supplementary Digital Content

This guide is organized by the main-text claims to be verified. Page numbers indicate the starting page of each item in this file (Supplementary Digital Content); material archived in Supplementary File 2 is marked "File 2".

| Claim in the main text | Where to check | Page |
| --- | --- | --- |
| Course of the study, registrations and deviations | S2.1 Registrations; S2.7 Deviations relevant to protocol version 3.0; S2.8 Checks, correction and post hoc stress test after the confirmatory analysis; full deviation log: File 2, A2 | p. 5; p. 11; p. 14 |
| Definition and selection of each cohort | S7 Definitions by cohort; S8.9 Detailed procedure groups (Table S8.9a); Fig. 1 | p. 39; p. 63 |
| Confirmatory hypotheses: results and sensitivity analyses | S10.2 (CH1–CH3b and O4; Figure S10.2a); S10.3 (secondary analyses 1– | p. 72; p. 76; p. 79; p. 66 |

| Claim in the main text | Where to check | Page |
| --- | --- | --- |
| | 7); S10.5 (Figure S10.5a); power simulation: S9 | |
| Specification approximation and the 2020 public rules | S11.1, item 1 (specification against engine); Table S11.1a (post hoc confidence intervals for kappa and the order of combining sources); S11.4 (Table S11.4a) | p. 82; p. 106; p. 114 |
| Factorial experiment (eight rule combinations) | S11.1, item 3; Figure S11.1a | p. 82; p. 106 |
| Indeterminate cases and the bounds from H and U | S11.1, item 4; definitions: S7 (part 8 of the table) | p. 82; p. 39 |
| Decomposition of the aggregation effect | S11.3 | p. 108 |
| Distance from the 15-minute limit, and intervals between readings | S11.5 (Tables A and B) | p. 122 |
| Indeterminate classifications: transitions under aggregation, coverage strata and characteristics (post hoc) | S11.9 (Tables S11.9a–S11.9j) | p. 165 |
| Cases excluded for inadequate blood-pressure data (post hoc) | S11.10 (Tables S11.10a–S11.10i) | p. 177 |
| Case-pool extension | S11.6 (Table B; Table E, patient-level cluster bootstrap intervals; Figure S11.6a) | p. 128 (Table B: p. 130); p. 134; p. 139 |
| Reclassification and outcome risk | S12.0 (Tables S12.0a–S12.0c, summary across cohorts); S12.1; main text Fig. 3 | p. 184; p. 186 |
| Robustness of the bootstrap intervals | S12.4; S12.2 (failures; full text: File 2, A12.18); S12.3 | p. 201; p. 199; p. 200 |
| Discovery cohort and earlier analyses | S3 (S3.1, S3.4, S3.5); Table S4.0 (registered modules of plans v1.1 and v2.0); Table S5.0 (post hoc sets); full texts: File 2, A12 | p. 20; p. 29; p. 33 |
| List of post hoc analyses | S2.7 (post hoc analyses after registration); S2.10 (confidence intervals added before submission); S3.5 (discovery cohort); Table S5.0 | p. 11; p. 19; p. 25; p. 33 |
| Checklist before comparing the indicator (Box S1) | S11.7 | p. 140 |
| Record-masking stress test (post hoc) | S11.8 (Tables S11.8a–S11.8i); further tables and records: File 2, A13 | p. 142 |
| Reporting checklists | S1 (STROBE and RECORD) | p. 2 |

### S1. STROBE and RECORD checklists

This section gives the locations of the completed STROBE checklist for cohort studies and of the completed RECORD checklist, both provided as separate files. Sources: STROBE checklist for cohort studies, version 4 (PDF, www.strobe-statement.org; the item wording is reproduced verbatim in the completed checklist); RECORD checklist

(Word file, www.record-statement.org; licensed under CC BY 4.0). STROBE: von Elm et al. (reference 19 of the main text); RECORD: Benchimol et al. (reference 20). Locations refer to sections of the main manuscript and of this file; page numbers will be added after typesetting. For STROBE items 8 and 13–15, which request separate information for exposed and unexposed groups, exposure was analyzed as a continuous measure and characteristics are given by cohort.

| Item | Topic | Location |
| --- | --- | --- |
| STROBE 1(a) | Design in title or abstract | Title |
| STROBE 1(b) | Informative abstract | Abstract |
| STROBE 2 | Background/rationale | Introduction, paragraphs 1–2 |
| STROBE 3 | Objectives | Introduction, paragraph 3; Methods, Confirmatory hypotheses, paragraph 1 |
| STROBE 4 | Study design | Methods, Ethics and registration, paragraph 2; Fig. 1 |
| STROBE 5 | Setting | Methods, Data and cohorts, paragraph 1; Results, paragraph 1; Fig. 1; Supplement S7 |
| STROBE 6(a) | Participants: eligibility and selection | Methods, Data and cohorts, paragraph 1; Methods, Reclassification and outcome, paragraph 1; Methods, Confirmatory hypotheses, paragraph 1; Supplement S7; Supplement S8 |
| STROBE 6(b) | Participants: matching | Not applicable: no matching was used. |
| STROBE 7 | Variables | Methods, Computation rules and determinability, paragraphs 1–5; Methods, Reclassification and outcome, paragraph 1; Methods, Confirmatory hypotheses, paragraphs 1–2; Supplement S7; Supplement S8 |
| STROBE 8 | Data sources/measurement | Methods, Data and cohorts, paragraph 1; Methods, Computation rules and determinability, paragraphs 1–2; Supplement S7; Supplement S8.7–S8.8 |
| STROBE 9 | Bias | Methods, Ethics and registration, paragraph 2; Methods, Confirmatory hypotheses, paragraph 2; Discussion, paragraph 7; Supplement S2 |
| STROBE 10 | Study size | Methods, Confirmatory hypotheses, paragraphs 1–2; Results, paragraph 1; Fig. 1; Supplement S9 |
| STROBE 11 | Quantitative variables | Methods, Computation rules and determinability, paragraphs 3–5; Methods, Confirmatory hypotheses, paragraphs 1–2; Supplement S7 |
| STROBE 12(a) | Statistical methods | Methods, Computation rules and determinability, paragraphs 3–5; Methods, Reclassification and outcome, paragraph 1; Methods, Confirmatory hypotheses, paragraphs 1–2 |
| STROBE 12(b) | Subgroups and interactions | Methods, Computation rules and determinability, paragraph 3; Methods, Reclassification and outcome, paragraph 1; Supplement S10.3 |

| Item | Topic | Location |
| --- | --- | --- |
| STROBE 12(c) | Missing data | Table 1; Supplement S7 |
| STROBE 12(d) | Loss to follow-up | Not applicable: outcomes refer to the index admission and were taken from the hospital record of every patient; patients without a computable outcome are counted in Supplement S7. |
| STROBE 12(e) | Sensitivity analyses | Methods, Computation rules and determinability, paragraphs 2, 3 and 5; Methods, Reclassification and outcome, paragraph 1; Methods, Confirmatory hypotheses, paragraph 2; Supplement S10; Supplement S12 |
| STROBE 13(a) | Participants: numbers at each stage | Results, paragraph 1; Fig. 1; Supplement S7 |
| STROBE 13(b) | Participants: reasons for non-participation | Fig. 1 |
| STROBE 13(c) | Participants: flow diagram | Fig. 1 |
| STROBE 14(a) | Descriptive data | Table 1 |
| STROBE 14(b) | Missing data per variable | Table 1 |
| STROBE 14(c) | Follow-up time | Table 1 |
| STROBE 15 | Outcome data | Results, paragraph 1; Table 1 |
| STROBE 16(a) | Main results: unadjusted and adjusted estimates | Results, Outcome risk in reclassified patients, paragraphs 1–2; Results, Confirmatory outcome associations, paragraphs 1–2; Methods, Confirmatory hypotheses, paragraph 2; Fig. 3; Figure S10.2a; Supplement S10.6 |
| STROBE 16(b) | Main results: category boundaries | Methods, Computation rules and determinability, paragraphs 2 and 4; Methods, Confirmatory hypotheses, paragraph 1; Results, Confirmatory outcome associations, paragraph 1; Table 1 |
| STROBE 16(c) | Main results: absolute risk | Results, Outcome risk in reclassified patients, paragraphs 1–2; Fig. 3 |
| STROBE 17 | Other analyses | Results, Rule agreement and determinability, paragraphs 1–7; Results, Confirmatory outcome associations, paragraphs 1–2; Table 2; Fig. 2; Supplement S10; Supplement S11; Supplement S12 |
| STROBE 18 | Key results | Discussion, paragraph 1 |
| STROBE 19 | Limitations | Discussion, paragraph 7 |
| STROBE 20 | Interpretation | Discussion, paragraphs 2–6; Discussion, paragraph 8 |
| STROBE 21 | Generalisability | Discussion, paragraph 7 |
| STROBE 22 | Funding | Title page (Disclosures) |
| RECORD 1.1 | Type of data and databases in title or abstract | Title; Abstract, Methods |
| RECORD | Region and time frame in title | Not in the title or abstract; region and period in Methods, |

| Item | Topic | Location |
| --- | --- | --- |
| 1.2 | or abstract | Ethics and registration, paragraph 1, and Data and cohorts, paragraph 1 (MOVER dates are shifted); Supplement S7 |
| RECORD 1.3 | Database linkage in title or abstract | Not applicable: no linkage between databases; each database was analyzed separately. |
| RECORD 6.1 | Methods of population selection (codes, algorithms) | Methods, Data and cohorts, paragraph 1; Supplement S7; Supplement S8 |
| RECORD 6.2 | Validation of selection codes | Supplement S8 |
| RECORD 6.3 | Linkage flow diagram | Not applicable: no linkage of databases. |
| RECORD 7.1 | Codes and algorithms for exposures, outcomes and confounders | Supplement S7; Supplement S8 |
| RECORD 12.1 | Access to the database population | Methods, Ethics and registration, paragraph 1; Declarations (Data availability) |
| RECORD 12.2 | Data cleaning | Methods, Computation rules and determinability, paragraphs 1–2; Supplement S7; Supplement S8.7–S8.8 |
| RECORD 12.3 | Data linkage | Not applicable: no linkage across databases or to other data; MOVER tables were joined by case and patient identifiers within the database, and VitalDB clinical tables and tracks by case identifier; Declarations (Data availability) |
| RECORD 13.1 | Selection of the study population | Methods, Data and cohorts, paragraph 1; Fig. 1; Supplement S7 |
| RECORD 19.1 | Implications of routinely collected data | Discussion, paragraphs 7–8 |
| RECORD 22.1 | Access to protocol, data and code | Declarations (Data availability); Supplement S2 |

### S2. Study history, registration, and integrity

#### S2.1 Registrations

- Version 1.1 (supplementary plan, Modules A–D): Open Science Framework, https://osf.io/4dp58, registered 11 October 2026.
- Version 2.0 (supplementary plan, Modules E, F, H, I and two sensitivity models): https://osf.io/dujma, registered 14 October 2026 (16:58 Taipei time).
- Version 3.0 (the present protocol; Modules C1, M and L): https://osf.io/u49w2, registered 23 October 2026 (16:28 Taipei time). The registration includes the registration copy of the protocol (PDF), the English list of implementation choices and the frozen analysis code package.
- The discovery analysis was not registered; its protocol and code were committed to a local git repository before the exposure–outcome association was examined.

An earlier draft of the version 3.0 protocol included a descriptive module (Module K) on the case-mix fairness of the indicator across care contexts (after-hours versus daytime, non-elective versus elective). It was removed before registration for three reasons documented in the protocol (Section 9.8): urgency in MOVER is derived rather than recorded; the populations do not match the protocol's question; and a single-institution comparison of care contexts does not address the clinician or hospital comparisons for which quality measures are used. No intraoperative measure was computed for Module K.

#### S2.2 Key tags and commits of the git repository

Tags mark the events in Fig. 1, the registered runs and later checks; commits and dates are read from the repository and listed chronologically.

Tags for the events in Fig. 1 are listed below. The complete chronological list through 27 October 2026 (with commits and dates) was moved to Supplementary File 2 (A12.1), and clean-environment reproduction is described in S2.6. Three release tags from 26 and 27 October 2026 are not in that list: `u36-release-r1` (eececbd), `u36-release-r2` (32c85e3) and `u37-release-r1` (427bb66); `ms-draft-v8c-pre`, listed there without its commit, is at ec9724d. Tags added after 27 October 2026 are the last rows of the table below; the submitted version corresponds to tag `ms-final-v19`.

| Tag | Commit | Date | Meaning |
| --- | --- | --- | --- |
| — (commit, no tag) | 1d6ebee | 2026-10-09 | Discovery analysis: protocol and code frozen in the local repository before the main analysis (first run 15 seconds later) |
| `v2-post-review-r1` | bf49b04 | 2026-10-10 | Discovery analysis, final reviewed state (protocol committed locally before the exposure–outcome association was examined) |
| `u23-plan-r1` | 206e028 | 2026-10-20 | Post hoc set U23: plan committed before running (start of the post hoc analyses in Fig. 1) |
| `c0b-exposure-r3` | d84af83 | 2026-10-21 | Confirmation cohort exposure (no outcome read) |
| `u26-real-r1` | 90ca542 | 2026-10-21 | Post hoc set U26 (discovery reference values for version 3.0) |
| `v3-prereal-freeze-r2` | 597159d | 2026-10-22 | Version 3.0 code freeze after text revision (analysis code unchanged) |
| `v3-registered` | a87dad1 | 2026-10-23 | Registration record of version 3.0 |
| `v3-real-r1` | 0ccd810 | 2026-10-23 | Confirmation analyses: two independent real runs |
| `u41-acceptance-r1` | e204bfc | 2026-10- | Post hoc acceptance test U41 A: frozen functions |

| Tag | Commit | Date | Meaning |
| --- | --- | --- | --- |
| | | 28 | run on 20 synthetic cases |
| `u41b-cluster-r1` | 0c9821a | 2026-10-28 | Post hoc U41 B: patient-level cluster bootstrap of the case-pool pass rates (U35) |
| `u42-d3fix-code-r1` | 43baac6 | 2026-10-30 | Correction of one function of the five-minute median branch (Supplement S2.8) |
| `u43-r1` | 9513b48 | 2026-10-31 | Post hoc feasibility counts for the record-masking stress test (exposure data only, no masking) |
| `u42-d3fix-r1` | 27e579f | 2026-10-31 | Reruns after the correction completed; outcome results byte-identical |
| `u44-code-dev-r1` | 59292d2 | 2026-11-01 | Record-masking stress test: code and synthetic tests |
| `u44-devrun-r1` | 75b55b8 | 2026-11-01 | Record-masking stress test: development-set trial (program checks and run times only) |
| `u44-plan-r1` | 3ded2be | 2026-11-01 | Record-masking stress test: plan frozen (protocol/U44_plan.md) |
| `u44-present-r1` | 98f203e | 2026-11-01 | Record-masking stress test: presentation commitment committed before any result |
| `u44-prereal-r1` | e699d30 | 2026-11-01 | Record-masking stress test: formal driver completed, before the formal runs |
| `u44-r1` | d0358d5 | 2026-11-01 | Record-masking stress test: two independent formal runs, byte-identical |
| `u45-release-r4` | b3d6387 | 2026-11-01 | Draft public code package r4 (prepared locally, not released) |
| `ms-draft-v9-pre` | 25b38fa | 2026-11-02 | Draft v9 |
| `u47-repro-r1` | aa4e60d | 2026-11-02 | Record-masking stress test reproduced from a clean copy of tag u44-r1, byte-identical |
| `ms-draft-v9b-pre` | eefc2ca | 2026-11-03 | Draft v9b |
| `ms-draft-v10-pre` | e641118 | 2026-11-03 | Draft v10 |
| `ms-draft-v11-pre` | 368c04e | 2026-11-03 | Draft v11 |
| `ms-draft-v11b-pre` | d5303e4 | 2026-11-04 | Draft v11b |
| `ms-draft-v12-pre` | 58ca5f1 | 2026-11-04 | Draft v12 |
| `ms-draft-v13-pre` | 3c309c8 | 2026-11-04 | Draft v13 |
| `ms-draft-v14-pre` | 233c659 | 2026-11-05 | Draft v14 |
| `ms-draft-v14b-pre` | d9becc0 | 2026-11-05 | Draft v14b (Declarations split into paragraphs; text unchanged) |
| `ms-draft-v15-pre` | 025a7ed | 2026-11-05 | Draft v15 |
| `u65-plan-r1` | 56ff5d5 | 2026-11-07 | Indeterminate classifications (post hoc, descriptive): plan committed before running (protocol/U65_plan.md) |
| `u65-r1` | aa6fac4 | 2026-11-07 | Indeterminate classifications (post hoc, descriptive): two independent runs, byte-identical |

| Tag | Commit | Date | Meaning |
| --- | --- | --- | --- |
| `ms-draft-v16-pre` | 8944f79 | 2026-11-07 | Draft v16 |
| `u67-plan-r1` | 642569e | 2026-11-07 | Cases excluded for inadequate blood-pressure data (post hoc, descriptive): plan committed before running (protocol/U67_plan.md) |
| `u67-r1` | 625a6b5 | 2026-11-07 | Cases excluded for inadequate blood-pressure data (post hoc, descriptive): two independent runs, byte-identical |
| `u68-plan-r1` | 96d3b65 | 2026-11-07 | Test cases with expected values derived from the written rules (method check, synthetic data only): plan committed before the code was written (protocol/U68_plan.md) |
| `u68-program-r1` | e4ee5b8 | 2026-11-07 | Test cases: program results committed before the sealed expected values were opened |
| `u68-r1` | ca1ed1b | 2026-11-07 | Test cases: comparison with the expected values and checks completed (Supplement S2.8) |
| `ms-draft-v17-pre` | d05cbb8 | 2026-11-08 | Draft v17 |
| `u68b-plan-r1` | 67571f8 | 2026-11-08 | Hand calculation by the first author (method check, synthetic data only): plan committed before the code was written (protocol/U68b_plan.md) |
| `u70-r1` | 7f10829 | 2026-11-08 | Implementation and procedural decision log compiled for author verification (Supplementary File 2, A11) |
| `u68b-author-r1` | 87b0b70 | 2026-11-08 | Hand calculation: the first author's record committed before the program ran |
| `u68b-program-r1` | ed405e3 | 2026-11-08 | Hand calculation: program results committed before the sealed expected values were opened |
| `u68b-r1` | 4ea7c4b | 2026-11-08 | Hand calculation: comparison completed (Supplement S2.8) |
| `ms-draft-v18-pre`, `ms-draft-v18-pre2`, `ms-draft-v18-pre3` | 47bd2fa, d562840, b61e247 | 2026-11-15 to 2026-11-17 | Trial assemblies with placeholders (not submitted) |
| `ms-draft-v18-pre4b`, `ms-draft-v18-pre5`, `ms-draft-v18-pre7` | 368a2c0, 61fe379, 9c21505 | 2026-11-22 to 2026-11-24 | Trial assemblies with placeholders (not submitted) |
| `f19-plan-r1` | bc8fb6d | 2026-12-07 | Confidence intervals added before submission (post hoc): plan committed before the code was written (protocol/F19_plan.md; Supplement S2.10) |
| `f19-a-r1` | af3f767 | 2026-12-08 | Confidence intervals for kappa and for the order of combining sources, exposure data only; two runs with byte-identical outputs (Table S11.1a) |
| `f19-code-r1` | a31ed6d | 2026-12-08 | Code for the confidence intervals and the test of nonlinearity of the registered spline models, tested on synthetic data before the run on real data |
| `f19-real-r1` | 1f4b69b | 2026-12-08 | Spline intervals and test of nonlinearity: two runs started by the first author, with byte-identical results (Supplement S10.3) |
| `ms-final-v19` | submitted | 2026-12- | Submitted version of the manuscript and |

| Tag | Commit | Date | Meaning |
| --- | --- | --- | --- |
| | version | 10 | supplementary files (Supplement S2.9) |

Full text: Supplementary File 2, A12.1.

#### S2.3 Masked runs and repeated runs

- Protocol version 3.0, §7 ("Integrity procedures", lines 454–479 of the registered protocol), specifies masked runs on real data before registration (outcomes permuted across patients; outputs deleted unopened after the freeze), code freezing, and two independent real runs after registration.
- Before the version 3.0 freeze, the masked run was carried out twice; both runs completed and the SHA-256 hashes of all result files were identical (99_verify check V28c).
- After registration, every confirmation-cohort task (Modules C1, M and L) was run twice in independent processes (tag v3-real-r1); all 63 result files were byte-identical. Six attempts that failed because of local software-environment errors were repeated before success; the failed attempts and their error lines are listed in Supplementary File 2 (D-U29-2).
- For versions 1.1 and 2.0, see Supplementary File 2, A4.

#### S2.4 Frozen code and registration files

- Frozen analysis code package (uploaded with the version 3.0 registration): SHA-256 `c2e036a6d0f44c15abb6c976530e84c6b5da1f25faea5dae878edecfe63918c8`.
- Registration copy of the protocol (PDF): SHA-256 `5eb15f5051e84d467026d71c4d12914b0fe944be24698d5080ebe1d5ac3fb417`.
- English list of implementation choices: MD5 `8b1ba6d45779cf75406a72ad2606f316`.
- The analysis code was frozen at tag v3-prereal-freeze-r2; an earlier freeze (v3-prereal-freeze) differs only in the protocol text.

#### S2.5 Software

- R version 4.6.1 (2026-06-24 ucrt), with a locked package environment (renv). Package versions: data.table 1.18.6.1; arrow 25.0.1; logistf 1.26.1; Hmisc 5.3.0; rms 8.1.1; survival 3.8.6; mice 3.19.0; WeightIt 2.0.0; cobalt 5.0.0; EValue 4.1.4; ggplot2 4.0.3; digest 0.6.39; rmarkdown 2.32; pdftools 3.9.1.
- Documents were converted with pandoc (bundled with RStudio); the registration copy was printed to PDF with headless Chrome.

All R scripts were executed locally on the first author's computer under rules restricting outputs to aggregate summaries, and automated scans of project logs and manuscript files found no MOVER patient or case identifiers (Supplementary File 2, A9). MOVER was accessed under its data use agreement, and VitalDB clinical tables (PhysioNet version 1.0.0, CC BY 4.0) and blood-pressure tracks (api.vitaldb.net) were used under their published terms.

Supplement S10–S12 are English translations of internal reports; a scripted check confirmed identical numbers in each line (Supplementary File 2, A4).

#### S2.6 Reproduction in a clean environment

- On 24 October 2026 the repository was cloned from a git bundle into a separate folder, and the registered analyses were rerun from tag v3-real-r1 with R 4.6.1 and the project's package library. The data folders, which are not part of the repository, were linked read-only.
- All 63 result files of Modules C1, M and L were byte-identical to those of the registered runs.
- Table 1 and Figures 1–4 of an earlier draft, regenerated in the clone from tag ms-draft-v4-pre2, were identical to the committed versions: the tables byte for byte and cell by cell, the PNG files byte for byte, and the PDF files apart from their embedded creation time.
- Three attempts that failed because of local software-environment errors (two locked-binding errors and one process crash without output) were repeated.

- Two attempts failed because a read-only data link and a summary report outside the repository were missing; both were rerun after the link or file had been added.
- Details: Supplementary File 2.

#### S2.7 Deviations relevant to protocol version 3.0

One sentence per entry; the full entries, with reasons and timing, are in Supplementary File 2.

**Before registration** - Because 961 manually entered cuff records in 104 confirmation-cohort cases were not on whole minutes, Step 3 of protocol §5 was revised on the MOVER specification side to assign each timestamp to the minute in which it falls; this revision was based on exposure data only. - The masked drill was moved to a shell scheduler that runs each of the nine jobs in its own process with up to 8 attempts; the record of the public specification was kept as text, because the MPOG pages require a login. - The author confirmed the list of implementation choices before the code freeze and changed four of them. - A second registration-copy generator was added, differing from the frozen one only in layout and page-count reporting. The frozen file was left unchanged, and two checks of the registration files were added. - The title of the appendix holding the text record of the specification was corrected, and an English translation of the implementation choices was added; neither touched code or outcomes. - The power simulation was rerun (U27 r2) with the procedure grouping of the registered protocol. Only simulated outcomes were used. - The protocol text was revised after external review and refrozen (tag v3-prereal-freeze-r2). The analysis code was unchanged: 37 of the 38 frozen files were byte-identical in both freezes, the protocol being the 38th. - For the refreeze, the frozen tag used by the verification script was read from the appendix of frozen files, and the layout of the registration-copy generator was changed before the freeze.

**After registration** - D-U29-1: protocol §5 states that all discovery-cohort timestamps fall on whole minutes, but 51 discovery-cohort cases have readings that do not. The specification side assigned readings to minutes in all MOVER populations alike, so the results follow the registered algorithm. - D-U29-2: the run script repeated 6 attempts that had failed because of local software-environment errors, although the run rules required stopping on any error. The results are deterministic, and the 63 result files of the two independent runs were byte-identical. - D-U29-3: bootstrap failures in Module L are reported as counts, as the protocol requires, with percentile intervals from the successful resamples (Supplement S12). - D-U29-4: the protocol gives 738 of the 745 VitalDB arterial-line cases for the secondary contrast of Module L, but 725 cases were complete on the variables required by the frozen complete-case filter, which included two variables not in the model (Supplement S7). The analysis rules did not change. - U29b (post hoc checks after registration; tag u29b-checks-r1; code and exposure data only, no frozen file changed): the checks underlying D-U29-1 and D-U29-3 (records not on whole minutes; handling of failed bootstrap resamples), the code path for minute assignment, the sign of ΔAIC in secondary analysis 3 and the rows of item 6 with an estimate of exactly zero (Supplement S11.2). - U29c (post hoc, plan committed before running): all Module L bootstrap failures were Firth fitting errors in resamples that lacked a sparse group. The registered results are unchanged (Supplement S12.2). - U29d (post hoc, plan committed before running): the Module L intervals were re-estimated with a fractional-random-weight bootstrap and, in VitalDB, with ASA 3–5 merged; the registered results are unchanged (Supplement S12.4). - U31F (post hoc, plan committed before running): module M was recomputed under an unverified description of the BP-03 exclusions found as a search-engine excerpt (ASA 5–6 and organ procurement; baseline MAP below 60 mmHg). The scenario is exploratory and is reported only in Supplementary File 2. - U30 (post hoc, plan committed before running): the effect of five-minute median aggregation was decomposed by case, minute and cause, using exposure data only (Supplement S11.3). - U32 (post hoc, plan committed before running, after a STROBE self-check): unadjusted estimates (Supplement S10.6) and postoperative length of stay (Table 1) were added. - U25d (post hoc and descriptive, after all results were known): outcomes O1–O4 of the confirmation cohort by sex, without any exposure and without a model (Supplement S10.4). - Protocol §2 gives the VitalDB source as PhysioNet version 1.0.0, but only the clinical tables came from PhysioNet; the blood-pressure tracks were downloaded through the VitalDB Web API, as in plans v1.1 and v2.0, and were not checked against the PhysioNet tracks. - U33 (post hoc, plan committed before running):

module M was recomputed under the baseline exclusion and artifact rule of the 2020 public version of BP-03 (Supplement S11.4). - U34 (post hoc, plan committed before running; exposure data only): we described the minutes of hypotension in uncovered time needed for indeterminate cases to reach the 15-minute limit, and how indeterminate classification related to reading intervals and MPOG's gap measure BP-02 (Supplement S11.5). - U35 (post hoc, plan committed before running): BP-03 pass rates under six implementations were computed from exposure data in all eligible adult anesthetics in MOVER and in eligible VitalDB cases with an arterial channel (Supplement S11.6). - U41 (post hoc method check, after all registered and U35 results were known; plan committed before the code was written): independent re-implementations of the specification algorithm from its written rules (without access to the original code or outputs) were compared with the frozen code on synthetic test cases, identifying one error in the five-minute median branch (see U42); confidence intervals for the case-pool pass rates were also re-estimated by patient-level cluster bootstrap (Supplement S2.8 and S11.6). - U42 (correction of that error; plan committed before the code was changed): the frozen function was corrected at one point and every analysis that used it was rerun twice from clean copies; outcome results were byte-identical and only five-minute-median exposure values changed (Supplement S2.8). - U43 (post hoc feasibility inventory, exposure data only): eligible reference cases, window lengths and cuff recording intervals were counted before the plan of the stress test was frozen, without masking any record (Supplement S2.8). - U44 (post hoc stress test, exposure data only; plan frozen and presentation fixed before any result was produced): masks derived from recorded cuff times were applied to near-complete arterial reference records, and the specification algorithm was rerun on the arterial source alone (Supplement S11.8). - U45 (public code package, prepared locally and not uploaded): the code, tests and plans of U42 to U44 were added to the public code repository (https://github.com/DocDu-1101/ioh-indicator-computation), which was made public at submission. - U65 (post hoc and descriptive, plan committed before running; exposure data and the non-outcome variables of Table 1 only, no outcome read): indeterminate classifications were described by their transitions under five-minute median aggregation, by record coverage and by patient, operative and monitoring characteristics (Supplement S11.9). - U67 (post hoc and descriptive, plan committed before running; exposure data and the non-outcome variables of Table 1 only, no outcome read): the cases excluded for inadequate blood-pressure data were counted by reason, classified under the specification approximation and compared with the included cases (Supplement S11.10). - U68 (method check after all results were known; synthetic data only; plan committed before the code was written): the frozen code was run on synthetic test cases against rule-derived expected values sealed before the run; no departure of the code from a written rule was found, and counting details that the rules did not state were added to Supplement S7 (Supplement S2.8). - U68b (method check after all results were known; synthetic data only; plan committed before the code was written): on three new synthetic cases, the first author calculated six exposure results by hand before the program ran; all six agreed (Supplement S2.8). - R27 (8 November 2026; after pre-submission review of an earlier draft): main-text wording revised, three references added and the S2 transition table under the primary rule re-tabulated from existing outputs to include the share of indeterminate replicates that were reference-flagged (Table S11.8i); no new analysis. - F19 (7 and 8 December 2026; post hoc, after a review of the manuscript before submission; plan committed before the code was written): 95% CIs were added for the kappa values of main-text Table 2 and for the difference between the two orders of combining sources (exposure data only; Table S11.1a), and Wald 95% CIs and a test of nonlinearity for the registered spline models of secondary analysis 2 (Supplement S10.3); malignancy and non-elective status were counted for Table 1 from existing variables (Supplement S7; Supplement S2.10).

#### S2.8 Checks, correction and post hoc stress test after the confirmatory analysis (28 October to 8 November 2026)

After the confirmatory results were known, five further steps were taken; each is recorded in the deviation log (Supplementary File 2).

**Acceptance test (28 October 2026).** Without access to the original code or outputs, the specification algorithm was independently re-implemented from its written rules and compared with the frozen R code on synthetic test cases, with comparator outputs sealed beforehand. This check identified one defect in the five-minute median branch: a cuff value lower than a valid window median, recorded in the last minute of that window, was carried forward into the next invalid window. The registered text supports the corrected behavior.

**Correction (30 to 31 October 2026).** The frozen function was corrected at that one point, and every analysis that used it was rerun twice from clean copies of the repository; reruns that needed outcomes used the registered procedure. All outcome results, including the contrast of full resolution with five-minute median aggregation, were byte-identical, as stated in writing before the reruns; among exposure results, only five-minute-median values changed. In the main text, the correction changed one number, the range over five window starts in the confirmation cohort (Table 2; −12.2 to −10.9 before, −12.4 to −10.9 after), and Figure 2B was redrawn with the corrected values; changed values in Supplement S11 and Supplementary File 2 are marked where they appear. Separately from this correction, the protocol and a summary statement in the implementation notes frozen with the registration disagreed in one situation: a cuff value higher than the valid median, recorded in the last minute of the window and followed by an invalid window. The frozen behavior, which follows the protocol (§5, steps 4 and 6) and carries that value forward, was kept. A cuff value equal to the median, which the protocol does not address, is treated the same way, as stated in the correction plan beforehand; this applied to at most 4 arterial-line cases in a cohort and to 14 and 2 cases in the MOVER and VitalDB case pools (U42 step 4.2). Under the other reading, across the median combinations used for reported results, uncovered time rose in up to 31, 21 and 8 arterial-line cases in the confirmation, discovery and VitalDB cohorts and in 396 and 25 arterial-line cases in the MOVER and VitalDB case pools. Under the >15-minute rule, classifications changed only from not flagged regardless to indeterminate (up to 4 cases in a cohort and 26 in a case pool), and no flagged classification changed in those combinations. Under the ≥15-minute rule, up to 4 classifications changed in a cohort and 19 in a case pool, with direction not tabulated (U42 step 4.2; public code repository: output_safe/U42_impact_counts.md, where counts below 11 are suppressed). This other reading accounts for the single discrepancy in the U68b test cases.

**Record-masking stress test (30 October to 1 November 2026; post hoc, exposure data only).** A feasibility inventory counted eligible reference cases and summarized cuff recording intervals without masking any record. The plan was then frozen (1 November 2026, 10:49; repository tag u44-plan-r1), and the presentation of its results was fixed and committed (14:36; tag u44-present-r1) before the first formal run (started 16:26; completed 19:25). Before the plan was frozen, only these feasibility counts, and program checks and run times on a development set of 100 arterial-line cases of patients outside the study cohorts, had been seen. After the freeze and before any result, the following were added: a program check that results change in the direction fixed by construction across carry-forward limits, a faster version of one function with byte-identical output, a run-driver scheduling fix and a clarification of how a reading at the end of the monitoring period is counted. The summary report's run log was also corrected before the summary was written; none of these changed a result. Two independent runs produced identical analytic outputs (72 files). A third run from a clean copy of the tagged code reproduced the same files byte for byte (tag u47-repro-r1). Methods and results are in Supplement S11.8.

**Test cases with expected values derived from the written rules (7 November 2026; method check, synthetic data only).** Synthetic inputs and step-by-step expected values were prepared from the written rules: 17 exposure cases (16 in the MOVER format and 1 in the VitalDB format), covering the 15-minute boundary under both thresholds, missing window times, readings before the window, the arterial-line condition, systolic and diastolic records, the artifact limits, both orders of combining sources, the corrected five-minute median branch and the 240-second window rule; 11 patients for the outcome definitions; 11 patients for the covariate coding; and 1,500 synthetic patients for the confirmatory, Holm, AIC, E-value and Module L functions. The expected values, their derivations and check scripts were sealed in an archive before running the frozen code, including the U42 correction, twice in separate processes; the two runs were byte-identical, and the program results were committed (tag u68-program-r1) before the archive was opened. Intermediate quantities were compared, not only classifications: for each implementation, window length, minutes with MAP below and at or above 65 mmHg, uncovered minutes and both classifications; postoperative hours and the procedure-group 75th percentiles; covariate codes; and coefficients, standard errors, intervals, P values, AIC differences, standardized risks and E-values.

Of 249 planned rows, 237 could be compared: 230 agreed within prespecified tolerances and 7 differed. The other 12 were not compared because the frozen functions do not report those quantities separately (Holm thresholds, single AIC values and some standard errors); the results determined by them agreed. All 80 exposure rows agreed. Reviewing the 7 differences against the written rules confirmed that none was a departure of the code from a written rule. For one case without any valid reading, the program records the reading count as missing rather than zero; the eligibility decision is the same, and this detail, which the written rules did not state, is now given in Supplement S7. The other six concerned the exploratory Firth estimate for CH3b: the expected values used a Wald interval instead of the registered profile-likelihood interval, omitted the penalized likelihood-ratio P value, labeled the adjustment set differently and differed slightly in the convergence criterion (relative difference $1.6 \times 10^{-5}$ in the coefficient) and in the variance matrix underlying the standard error (1.1%). The reported estimate (1.03, 0.92–1.11) uses the profile-likelihood interval. For three eligibility rows, the written rules did not specify how readings are counted; the program's convention is now documented in Supplement S7.

Limits of this check: the file-reading statements at the start of four frozen functions were not executed, and their remaining statements were run unchanged on the synthetic inputs; the arterial-line subgroups of secondary analysis 4 were not run, because the synthetic data had no arterial-line column. Manual hand-calculation verification was performed separately in U68b below. Plan, scripts, inputs, the sealed archive and the comparison: public code repository, protocol/U68_plan.md and tags u68-plan-r1, u68-program-r1 and u68-r1.

**Hand calculation by the first author (8 November 2026; synthetic data only).** On three new synthetic cases, the first author calculated six exposure results by hand before the program ran; all six agreed with the program (one of 18 sealed rule-derived expected values, outside those six hand-calculated results, differed because it followed a summary note rather than the carry-forward rule; public code repository, tag u68b-r1).

**Table S2.8a. What each check verified and what it did not verify**

| Check (date; tags) | Inputs and reference | What it verified | What it did not verify |
| --- | --- | --- | --- |
| Independent specification re-implementations (28 October 2026; U41) | Synthetic test cases; independent implementations written from the specification without the original code or outputs | Agreement of the frozen code with the independent implementations, which found one defect in the five-minute median branch (corrected; outcome results byte-identical after the correction) | A misreading shared by implementations written from the same rules; reading and field mapping of the real data files |
| Expected values derived from the written rules (7 November 2026; U68) | Synthetic exposure, outcome, covariate and model inputs; expected values derived step by step from the written rules and sealed before the run | Of 249 planned rows, 237 were compared: 230 agreed, including all 80 exposure rows, and 7 differed, none adjudicated as a departure of the code from a written rule; 12 quantities are not reported separately by the frozen functions; intermediate quantities were compared | Manual hand calculation (verified separately in U68b); the file-reading statements of four functions were not executed; the arterial-line subgroups of secondary analysis 4 were not run |
| Hand calculation by the first author (8 November 2026; U68b) | Three synthetic cases not seen before; the author's record committed before the program ran | Six exposure results (engine, and the specification approximation at full resolution and with five-minute medians) agreed with the program | Synthetic cases only |
| Reruns and reproduction in a clean environment (Supplement S2.3 and S2.6) | Tagged code and the same data | Results are deterministic and reproducible | Correctness: a consistent error would be reproduced consistently |
| Masked runs, freezing and registration (Supplement S2.1–S2.4) | Repository tags and registrations | The order of steps relative to outcome linkage is recorded | Not a check of the computation |

#### S2.9 Manuscript revision and pre-submission verification (12 November to 10 December 2026)

Between 12 November and 10 December 2026, the authors revised the manuscript across successive drafts and verified all reported estimates, counts, citations, and table and figure entries against the tagged analytic outputs, the frozen code, and the registered protocols.

#### S2.10 Confidence intervals added before submission (7 and 8 December 2026)

After a review of the manuscript before submission, confidence intervals were added for quantities reported without them, together with a test of nonlinearity for the spline models, in one post hoc step (F19). Its plan was committed before the code was written (tag f19-plan-r1; protocol/F19_plan.md) and was not changed afterwards. No registered result, frozen file or reported point estimate changed; each new interval was computed only after the program had reproduced the corresponding published values exactly.

- **Kappa (exposure data only; tag f19-a-r1).** Percentile 95% CIs for the 12 kappa values in main-text Table 2 came from the same 2,000 patient-level bootstrap resamples, with the same seeds and frozen functions, that gave the published intervals for the net differences; the recomputed limits of the net differences equaled the stored values, and kappa was defined in every resample. Where per-case classifications had not been stored (the 2020 public rules, and five-minute medians after the correction described in S2.8), they were recomputed from exposure data with the frozen code and matched the stored results (Table S11.1a).
- **Order of combining sources (exposure data only; tag f19-a-r1).** The difference in flagged proportion between carrying each source forward before taking the higher value and combining sources first was given percentile 95% CIs from 2,000 new patient-level resamples (seed 20261207), for all cases and for arterial-line cases in each cohort (Table S11.1a).
- **Spline models of secondary analysis 2 (tags f19-code-r1 and f19-real-r1).** Wald 95% CIs for the odds ratios at 15, 30 and 60 versus 0 minutes and a 1-df Wald test of the nonlinear spline term were added for O1, O2 and O4 (Supplement S10.3). The program refitted the registered models and would have stopped without writing any interval unless every frozen estimate was reproduced exactly; all were. As fixed in the plan, the P values are descriptive, the results are not reported in the main text, and no further spline analysis was done.

Part A was run twice, unattended, with byte-identical outputs. Part B reads outcomes; the first author started it through the run gate of the frozen code, which permits outcome reading only after registration, and its two runs gave byte-identical results. Three attempts started a few minutes earlier were stopped by the gate before any data were read, because the passphrase had been mistyped; they are recorded in the deviation log. In the same step, malignancy and non-elective status were counted for Table 1 from existing variables (Supplement S7), and the descriptions in main-text Table 3 were checked against the code. Plan, code, tests and results are recorded under the four tags in Supplement S2.2.

### S3. Discovery cohort

The discovery cohort comprised 730 MOVER patients undergoing major gastrointestinal cancer resection. The primary analysis, prespecified in a locally committed protocol that was not publicly registered, estimated the association between cumulative minutes of MAP below 65 mmHg and prolonged stay or in-hospital death (183 events, 25.1%). The overall spline test gave $P = 0.004$ and the linear OR per 10 minutes was 1.10 (95% CI 1.04–1.17); without adjustment for case duration it was 1.17. Post hoc, an indicator of 15 minutes or more fitted worse than linear minutes ($\Delta$AIC +10.6). The tables and figures below are those of the earlier full report; its verbatim text is in the online archive.

#### S3.1 Tables of the earlier report

**Table S3.1a. Effect estimates from the prespecified spline model and the secondary linear model**

| Quantity | Spline model (prespecified primary model) | Linear model (secondary) |
| --- | --- | --- |
| OR per 10 minutes [a] | 1.03 (0.82-1.29) | 1.10 (1.04-1.17) |
| OR, IQR contrast (27 vs 2 minutes) [b] | 1.12 (0.72-1.74) | 1.27 (1.10-1.46) |
| OR, 60 vs 0 minutes [b] | 1.53 (0.83-2.83) | 1.79 (1.27-2.51) |
| Standardized risk, all 0 minutes [b] | 22.3% (17.8-27.3) | 21.3% (17.8-25.0) |
| Standardized risk, all 15 minutes | 23.0% (19.7-26.5) | 23.4% (20.4-26.7) |
| Standardized risk, all 30 minutes | 24.4% (19.7-29.7) | 25.7% (22.5-29.0) |
| Standardized risk, all 60 minutes | 29.0% (22.9-36.2) | 30.5% (25.9-36.3) |
| Risk difference, 15 vs 0 minutes (percentage points) | 0.8 (-4.0 to 5.4) | 2.1 (0.9 to 3.4) |
| Risk difference, 30 vs 0 minutes | 2.1 (-5.5 to 10.1) | 4.4 (1.9 to 7.1) |
| Risk difference, 60 vs 0 minutes | 6.8 (-2.6 to 16.2) | 9.2 (3.8 to 15.5) |

| Quantity | Spline model (prespecified primary model) | Linear model (secondary) |
| --- | --- | --- |
| Average risk difference per additional 10 minutes | 0.9 (-1.1 to 3.0) | 1.5 (0.6 to 2.4) |
| E-value, per 10 minutes [a, c] | 1.14 / 1.00 | 1.28 / 1.16 |
| E-value, IQR contrast [b] | 1.31 / 1.00 | 1.51 / 1.28 |
| E-value, 60 vs 0 minutes [b] | 1.78 / 1.00 | 2.01 / 1.51 |

Values are estimates with 95% CIs. Standardized risks and risk differences are from g-computation with 1,000 bootstrap replicates. E-values are shown as point estimate / confidence limit (1.00 indicates that the confidence interval includes the null) and were calculated for a common outcome. Prespecified primary analysis: the spline model, with the overall test of spline terms ($P = 0.004$) as primary inference and the dose-response curve shown in Figure S3.7a. Linear model: secondary estimate; the protocol specified an OR per 10 minutes but its text did not specify the model (see Methods). [a] In the spline model, the OR per 10 minutes depends on the starting point; the contrast shown is 10 versus 0 minutes. [b] Post hoc: the IQR and 60-versus-0 contrasts, all g-computation quantities (standardized risks and risk differences, this row and the rows below it), and these E-values were added after the main results were seen (Supplementary File 2). [c] The E-value for the linear per-10-minute OR was planned (protocol robustness analysis 8); the spline 10-versus-0 E-value is post hoc.

#### Table S3.1b. Measurement processing and the estimated association (Module A and Module E)

| Version | MOVER (n = 320): ratio of ORs per 10 min [A] | MOVER: ratio of ORs, 60 vs 15 min [E1] | VitalDB (n = 738): ratio of ORs per 10 min [A] | VitalDB: ratio of ORs, 60 vs 15 min [E1] |
| --- | --- | --- | --- | --- |
| D1, every 3 min | 0.9987 (0.9970–0.9997) changed† | 0.993 (0.960–1.025) equivalent | 1.001 (0.994–1.009) negligible | 1.005 (0.968–1.042) equivalent |
| D2, every 5 min | 0.9961 (0.9916–0.9994) changed† | 1.004 (0.948–1.061) inconclusive‡ | 1.000 (0.991–1.009) negligible | 0.997 (0.949–1.041) inconclusive‡ |
| **D3, 5-min median (primary)** | **0.995 (0.984–1.004) negligible** | **1.050 (0.877–1.250) inconclusive** | **0.997 (0.984–1.010) negligible** | **0.979 (0.903–1.061) inconclusive‡** |
| D4, D3 + percentile binning | 0.995 (0.984–1.004) negligible | 1.047 (0.874–1.246) inconclusive | 0.998 (0.985–1.012) negligible | 0.985 (0.898–1.077) inconclusive |
| R1, per-minute (VitalDB only) | — | — | 1.002 (0.995–1.009) negligible | 1.010 (0.974–1.043) equivalent |

Ratios are processed version / reference, averaged over phases, with 95% CIs from 2,000 paired bootstrap resamples. Reference ORs per 10 minutes: MOVER 1.08, VitalDB 1.06. [A] Version 1.1 rule: changed (CI excludes 1); negligible (CI includes 1 and lies within 0.95–1.05); otherwise inconclusive. [E1] Version 2.0 rule with primary margin 0.95–1.05: equivalent = no difference detected and CI within the margin. † CI excludes 1 but lies within 0.95–1.05. ‡ Practically equivalent under the sensitivity margin (0.90–1.11).

#### Table S3.1c. Comparison of hypotension metrics (Module H)

| Metric | MOVER arterial-line (n = 320, 104 events): OR per IQR | ΔAIC | Lowest AIC (% of resamples) | VitalDB arterial-line (n = 738, 219 events): OR per IQR | ΔAIC | Lowest AIC (%) |
|---|---|---|---|---|---|---|
| H1 Cumulative minutes < 65 | 1.41 (1.07–1.85) | 0 | 4.2 | 1.11 (0.95–1.30) | 0 | 1.8 |
| H2 Minutes beyond 15 | 1.33 (1.06–1.67) | −0.09 | 12.6 | 1.06 (0.98–1.15) | −0.13 | 8.1 |
| H3 log(1 + minutes) | 1.43 (0.89–2.30) | 3.60 | 1.3 | 1.16 (0.89–1.51) | 0.71 | 7.8 |
| H4 Area under 65 mmHg | 1.45 (1.11–1.89) | −1.60 | 8.7 | 1.14 (0.99–1.32) | −1.63 | 23.2 |
| H5 Minutes < 55 | 1.42 (1.13–1.80) | −3.30 | 61.2 | 1.10 (0.99–1.22) | −1.55 | 33.7 |
| H6 Minutes in episodes < 3 min | 1.22 (0.86–1.75) | 4.64 | 1.1 | 1.06 (0.90–1.25) | 1.35 | 6.6 |
| H7 Minutes in episodes ≥ 10 min | 1.17 (1.02–1.34) | 0.87 | 10.2 | 1.14 (0.93–1.38)§ | 0.24 | 12.8 |
| H8 Minutes < 65 in first 30 min of monitoring | 1.12 (0.85–1.46) | 5.23 | 0.9 | 1.08 (0.87–1.35) | 1.33 | 6.0 |

ΔAIC is the AIC of the metric's model minus that of the H1 model (negative values indicate better fit). Lowest AIC: proportion of 2,000 bootstrap resamples in which the metric had the lowest AIC among the eight. Prespecified rule: preferred if ΔAIC ≤ −4 and lowest AIC in ≥ 70% of resamples; no metric met it. § IQR was 0; OR per 10 minutes. Results in the main MOVER cohort (n = 730) and the VitalDB primary cohort (H1–H5) are in Supplementary Table S4.5a.

#### S3.2 Analyzed surgeries versus surgeries excluded for inadequate blood-pressure data

Descriptive comparison in the discovery cohort (no outcome model): the 730 analyzed surgeries against the 65 surgeries in 45 patients excluded for inadequate blood-pressure data. Excluded surgeries were similar in age, sex, procedure type, approach and case duration; ASA physical status 4-5 was more common among them (fewer than 11 of the 50 excluded surgeries with a recorded ASA class, against 2.3% of analyzed surgeries).

Full text: Supplementary File 2, A12.2.

#### S3.3 Linear versus spline-derived quantities

Discovery analysis (local protocol, not registered). The prespecified primary analysis was the spline model (overall test $P = 0.004$). The linear OR per 10 minutes is a secondary estimate whose model was not specified in the protocol text; it was chosen as the main effect summary after the results, including the test of nonlinearity ($P = 0.556$), were seen. The contrasts of both models are reproduced below; the standardized risks (Table S3.3b) are in the full text.

**Table S3.3a. Contrasts (OR, 95% CI) and E-values (point / confidence limit; common outcome)**

| Contrast | Spline model (prespecified primary) | Linear model (secondary) |
| --- | --- | --- |
| Per 10 minutes (spline: 10 vs 0 minutes) | 1.03 (0.82-1.29); 1.14 / 1.00 | 1.10 (1.04-1.17); 1.28 / 1.16 |
| IQR, 27 vs 2 minutes | 1.12 (0.72-1.74); 1.31 / 1.00 | 1.27 (1.10-1.46); 1.51 / 1.28 |
| 60 vs 0 minutes | 1.53 (0.83-2.83); 1.78 / 1.00 | 1.79 (1.27-2.51); 2.01 / 1.51 |

Full text: Supplementary File 2, A12.3.

#### S3.4 Negative-control exposure

Minutes with MAP between 65 and 100 mmHg (median 245, IQR 172-382) were not associated with the outcome (OR per IQR of 210 minutes 0.63, 95% CI 0.38-1.04; $P = 0.073$). This exposure is not a valid negative control (Lipsitch M, Tchetgen Tchetgen E,

Cohen T. Negative controls: a tool for detecting confounding and bias in observational studies. Epidemiology. 2010;21(3):383-388. doi:10.1097/EDE.0b013e3181d61eeb). It correlates strongly with case duration (Spearman 0.90), and for a given case duration it equals monitored time minus minutes below 65 and above 100 mmHg, so it has a mechanical inverse relation to the primary exposure. An inverse association is therefore expected if the primary exposure is harmful, and this result provides no evidence about residual confounding.

#### S3.5 All sensitivity and post hoc analyses

| Analysis | Type | n | Estimate (95% CI) |
|---|---|---|---|
| Primary: spline model, overall test | Prespecified (primary) | 730 | $P = 0.004$ (nonlinearity $P = 0.556$); contrasts in Table S3.3a |
| Linear model, per 10 minutes | Secondary (model not specified in protocol text) | 730 | OR 1.10 (1.04-1.17) |
| IPW, gbm, ≥15 vs <15 minutes | Prespecified | 730 | OR 1.27 (0.87-1.83); balance failed (max SMD 0.190) |
| Minutes below 55 mmHg (per IQR, 4 minutes) | Prespecified | 730 | OR 1.17 (1.06-1.29) |
| AUC65 (per IQR, 156 mmHg·min) | Prespecified | 730 | OR 1.24 (1.09-1.40) |
| TWA65 (per IQR, 0.41 mmHg) | Prespecified | 730 | OR 1.25 (1.10-1.43) |
| ≥20% below baseline (per 10 minutes) | Prespecified | 702 | OR 1.00 (0.98-1.01) |
| ≥20% below baseline (per IQR, 116 minutes) | Post hoc rescaling | 702 | OR 0.97 (0.80-1.18) |
| Cancer diagnosis at index visit | Prespecified | 597 | OR 1.11 (1.04-1.18) |
| Excluding emergent procedures | Prespecified | 730 | Uninformative: emergency surgery could not be identified in MOVER (no emergency flag, no ASA "E" modifier; no procedure name in the cohort contained "emergent"), so the analysis equals the primary analysis (not shown in Figure S3.7b) |
| Arterial line only | Prespecified | 320 | OR 1.09 (1.03-1.16) |
| + intraoperative vasopressors | Prespecified | 730 | OR 1.10 (1.04-1.16) |
| BMI multiply imputed ($m = 20$) | Prespecified | 730 | OR 1.10 (1.04-1.17) |
| BMI complete case | Prespecified | 559 | OR 1.08 (1.02-1.15) |
| Non-home discharge (reduced model) | Secondary | 720–729 | OR 1.11 (1.05-1.18) |
| Acute kidney injury, unadjusted | Exploratory | 120 | OR 1.12 (1.01-1.25) |

| Analysis | Type | n | Estimate (95% CI) |
| --- | --- | --- | --- |
| Subgroup interactions (procedure type, chronic kidney disease, approach) | Exploratory | 730 | $P = 0.840, 0.584, 0.206$ |
| Entropy balancing, ≥15 vs <15 minutes | Post hoc | 730 | OR 1.25 (0.89-1.78) |
| + neuraxial anesthesia / epidural | Post hoc | 730 | OR 1.10 (1.04-1.17) |
| + baseline MAP | Post hoc | 702 | OR 1.09 (1.03-1.16) |
| + neuraxial + baseline MAP | Post hoc | 702 | OR 1.09 (1.03-1.16) |
| + blood-pressure source | Post hoc | 730 | OR 1.10 (1.04-1.16) |
| Case-duration tertile 1 (61-274 min) | Post hoc | 244 | OR 1.59 (1.03-2.47) |
| Case-duration tertile 2 (275-422 min) | Post hoc | 243 | OR 0.96 (0.81-1.15) |
| Case-duration tertile 3 (423-1,258 min) | Post hoc | 243 | OR 1.12 (1.05-1.19); interaction $P = 0.075$ |
| Excluding influential observations ($\lvert dfbetas \rvert > 2/\sqrt{n}$) | Post hoc | 684 | OR 1.21 (1.08-1.36) |
| Exposure winsorised at 99th percentile | Post hoc | 730 | OR 1.11 (1.04-1.17) |
| Discharge alive, cause-specific Cox | Post hoc | 730 | HR 0.96 (0.94-0.99); PH violated |
| Discharge alive, Fine-Gray | Post hoc | 730 | sHR 0.96 (0.94-0.98); with fewer than 11 deaths, necessarily close to the cause-specific model (not an independent confirmation) |
| Cause-specific Cox, exposure × log(time): HR on day 2 / 5 / 10 | Post hoc (pre-submission review) | 730 | 0.85 (0.81-0.90) / 0.93 (0.90-0.96) / 0.99 (0.97-1.02); Schoenfeld $P < 0.001$ for exposure and globally |
| Cause-specific Cox, piecewise: days 0-5 / 5-10 / >10 | Post hoc (pre-submission review) | 730 | 0.84 (0.79-0.89) / 0.99 (0.96-1.02) / 1.01 (0.97-1.05) |
| Excluding hepatobiliary surgeries | Post hoc (pre-submission review) | 716 | OR 1.10 (1.04-1.16); spline overall $P = 0.004$ |
| Outcome threshold at 90th percentile per procedure type (76 events) | Post hoc (pre-submission review) | 730 | OR 1.10 (1.03-1.17); spline overall $P = 0.019$ |
| log postoperative length of stay, linear regression (survivors) | Post hoc (pre-submission review) | 720–729 | Ratio of geometric means per 10 minutes 1.03 (1.01-1.04) |
| Excluding 21 surgeries with postoperative stay <1 day (probable discharge-time errors) | Post hoc (pre-submission review) | 709 | OR 1.10 (1.04-1.17); spline overall $P = 0.003$ |
| Calibration of primary model | Post hoc | 730 | Bootstrap-corrected (rms::calibrate, B = 200) mean absolute error 0.015; rms::validate (B = 200): C 0.772 apparent, 0.745 optimism- |

| Analysis | Type | n | Estimate (95% CI) |
| --- | --- | --- | --- |
| | | | corrected; calibration slope 0.85 corrected; Hosmer-Lemeshow P = 0.55 (apparent predictions) |
| Subset with preoperative hemoglobin and creatinine, diagnosis-based anemia and CKD | Post hoc (pre-submission review) | 111 | OR 1.08 (0.91-1.27) |
| Same subset, laboratory-defined anemia (Hb <13 g/dL men, <12 g/dL women) and CKD (eGFR <60) | Post hoc (pre-submission review) | 111 | OR 1.11 (0.94-1.30) |
| Exposure: monitor chosen at each time point (arterial if available, else cuff) | Post hoc (pre-submission review) | 730 | OR 1.11 (1.05-1.17); spline overall P = 0.002 |
| Exposure: monitoring coverage ≥95% only | Post hoc (pre-submission review) | 502 | OR 1.11 (1.03-1.19); spline overall P = 0.015 |
| Exposure: carry-forward limit 10 minutes | Post hoc (pre-submission review) | 730 | OR 1.10 (1.04-1.17); spline overall P = 0.004 |
| Exposure: carry-forward limit 5 minutes | Post hoc (pre-submission review) | 730 | OR 1.10 (1.04-1.16); spline overall P = 0.006 |
| Exposure: no carry-forward (each reading 1 minute; lower bound) | Post hoc (pre-submission review) | 730 | OR 1.09 (1.02-1.16); spline overall P = 0.029 |
| Exposure: anesthesia start to end window | Post hoc (pre-submission review) | 730 | OR 1.10 (1.04-1.17); spline overall P = 0.003 |
| Arterial vs cuff agreement (pairs within 2 minutes; 7,621 pairs, 329 surgeries) | Post hoc (pre-submission review) | — | Bias (arterial − cuff) −3.2 mmHg; 95% limits of agreement −32.8 to 26.4 mmHg (not adjusted for repeated pairs within surgeries); per-surgery mean difference −3.7 mmHg (between-surgery SD 9.1) |
| Case duration as rcs(log duration, 4) | Post hoc (pre-submission review) | 730 | OR 1.10 (1.04-1.16); spline overall P = 0.004 |
| + procedure type × log duration | Post hoc (pre-submission review) | 730 | OR 1.10 (1.04-1.16); interaction P = 0.331 (4 df) |
| Stratum: colorectal | Post hoc (pre-submission review) | 429 | OR 1.09 (0.98-1.22) |
| Stratum: pancreatic | Post hoc (pre-submission review) | 184 | OR 1.12 (1.04-1.21) |
| Stratum: other (gastric, esophageal, hepatobiliary) | Post hoc (pre-submission review) | 117 | OR 1.04 (0.82-1.33) |
| Blood loss and | Post hoc | — | Not analyzed (blood loss recorded in 79.3%, |

| Analysis | Type | n | Estimate (95% CI) |
| --- | --- | --- | --- |
| transfusion (as originally planned) | | | below the 80% threshold; transfusion could not be reliably identified) |
| Blood-loss subset, without blood loss | Post hoc (pre-submission review) | 579 | OR 1.08 (1.02-1.15); spline overall P = 0.044 |
| Blood-loss subset, + log(1 + blood loss, maximum record) | Post hoc (pre-submission review) | 579 | OR 1.08 (1.01-1.14); spline overall P = 0.070 |
| Blood-loss subset, + log(1 + blood loss, sum of records) | Post hoc (pre-submission review) | 579 | OR 1.08 (1.01-1.15); spline overall P = 0.060 |
| Excluding surgeries >24 h after admission (proxy for non-elective) | Post hoc (pre-submission review) | 657 | OR 1.11 (1.04-1.18); spline overall P = 0.004 |
| Relative threshold with baseline ≥2 h before entry | Post hoc, exploratory | — | Not analyzed (baseline available in 23.8%, below 50%) |

#### S3.6 Specification curve: details of all specifications

The specification-details file for the discovery analysis lists the analytic choices and estimates for each of the 576 original specifications, and a separate file in the same format covers the post hoc spline extension (216 specifications); both files were added during pre-submission review.

Full text: Supplementary File 2, A12.4.

#### S3.7 Figures of the discovery cohort

Figures S3.7a–i from the earlier discovery-cohort report show the spline curve for the prespecified primary analysis (S3.7a), the primary, sensitivity and secondary analyses (S3.7b), the specification curve across all 576 specifications (S3.7c), the Module F plasmode figure (S3.7d), calibration (S3.7e), the assumed causal structure (S3.7g), and three post hoc figures (S3.7f, S3.7h and S3.7i).

Full text: Supplementary File 2, A12.5.

### S4. Earlier registered analyses (plans v1.1 and v2.0)

Plan v1.1 (osf.io/4dp58) added a VitalDB replication (n = 1,326; OR per 10 minutes 1.06, 0.99–1.13, common minimal model; classified inconclusive) and a within-patient comparison of exposures from full-resolution and processed arterial data (MOVER n = 320; VitalDB n = 745). Five-minute median processing left the per-10-minute OR essentially unchanged (ratios 0.995 and 0.997), removed minutes mainly from brief episodes and moved 7%–8% of patients across a 15-minute cutoff. Plan v2.0 (osf.io/dujma) added clinically scaled contrasts, eight hypotension metrics (none preferred), tumor-type subgroups and a plasmode simulation.

*Note.* In these earlier registered analyses, as in the present study, VitalDB clinical data came from PhysioNet (version 1.0.0) and blood-pressure tracks from the VitalDB Web API (Section S2.7); historical text in Supplementary File 2 that names PhysioNet alone as the source of the tracks is retained verbatim.

**Table S4.0. Registered modules of plans v1.1 and v2.0 and the related analyses: summary.** Numbers are copied from the full text, which has been moved to Supplementary File 2 (A12.6–A12.10); the last column lists the corresponding section.

| Module (plan) | Question | Status | Main result (from the full text) | Against the prespecified rule | Full text |
| --- | --- | --- | --- | --- | --- |
| A (v1.1) | Does offline processing of arterial data change the OR per 10 minutes? | Registered | Ratio of ORs per 10 minutes, D3 (primary) against the reference: 0.995 (0.984–1.004) in MOVER and 0.997 (0.984–1.010) in VitalDB | negligible in both databases | S4.2 (A12.6) |
| A, full databases | Measurement error in cumulative minutes in all adult arterial-line surgeries (MOVER 8,292; VitalDB 3,325) | Post hoc, descriptive (exposure data only) | Episodes shorter than 3 minutes accounted for 65.4% (MOVER) and 83.1% (VitalDB) of the minutes lost under D3 | none (descriptive) | S4.3 (A12.7) |
| B (v1.1) | Does the discovery association replicate in VitalDB? | Registered | Common minimal model, OR per 10 minutes 1.10 (1.04–1.17) in MOVER and 1.06 (0.99–1.13) in VitalDB; VitalDB / MOVER 0.957 (0.878–1.042) | inconclusive: same direction, VitalDB CI including 1 | S4.2 (A12.6) |
| C (v1.1) | Day-14 outcome; longest continuous episode | Registered | Day-14 outcome: OR per 10 minutes 1.11 (1.03–1.19) in MOVER (44 events) and 1.01 (0.94–1.10) in VitalDB (141 | none; the full text calls the MOVER day-14 estimate unstable and finds no clear | S4.2 (A12.6) |

| Module (plan) | Question | Status | Main result (from the full text) | Against the prespecified rule | Full text |
|---|---|---|---|---|---|
| | | | events); longest episode, OR per 5 minutes 1.03 (0.82–1.30) and 0.96 (0.74–1.25) | independent association of the longest episode | |
| D (v1.1) | Unmeasured confounding | Registered | E-value for the linear OR per 10 minutes 1.28 (confidence limit 1.16) in MOVER and 1.18 (1.00) in VitalDB | none | S4.2 (A12.6) |
| Collinearity | Generalized variance inflation factors | Computed before registration of version 2.0, without outcome data | No covariate exceeded the prespecified threshold (largest 1.392) | below the threshold | S4.4 (A12.8) |
| E (v2.0) | Does processing change spline-based contrasts? | Registered | Primary contrast, D3, 60 versus 15 minutes: ratio of ORs 1.050 (0.877–1.250) in MOVER and 0.979 (0.903–1.061) in VitalDB | inconclusive in both databases (primary margin 0.95–1.05) | S4.5 (A12.9) |
| F (v2.0) | Plasmode simulation: performance of the version 1.1 procedure | Registered | When harm came from minutes in episodes shorter than 3 minutes (M5), D3 attenuated the log OR (true $\kappa$ 0.831 in P1 and 0.915 in P2) and the version 1.1 rule declared the estimate changed in 0.849 and 0.302 of replicates, against 0.043 and 0.107 when harm came from cumulative minutes (M1); false alarm (true $\rho$ within 0.99–1.01; declared changed) 0.420 | none (simulation) | S4.5 (A12.9) |
| H (v2.0) | Eight hypotension metrics | Registered | No metric met the prespecified rule for a preferred metric ($\Delta AIC \leq -4$ and lowest AIC in $\geq 70\%$ of resamples) in any population | no preferred metric | S4.5 (A12.9) |
| I (v2.0) | Association within tumor types | Registered | Likelihood-ratio test of the interaction $P = 0.990$ (main MOVER cohort) and 0.089 (VitalDB primary cohort) | no consistent heterogeneity | S4.5 (A12.9) |
| §2.6 (v2.0) | Models without case duration or without ASA class | Registered | Without log case duration, OR per 10 minutes 1.17 (1.10–1.23) in MOVER and 1.15 | none | S4.5 (A12.9) |

| Module (plan) | Question | Status | Main result (from the full text) | Against the prespecified rule | Full text |
|---|---|---|---|---|---|
| | | | (1.08–1.22) in VitalDB, against 1.10 (1.04–1.17) and 1.05 (0.98–1.12) in the full models; without ASA class 1.11 (1.05–1.17) and 1.05 (0.98–1.12) | | |

*P1 and P2: the MOVER (n = 320) and VitalDB (n = 738) arterial-line populations of Module A. The figures of Modules E, I and F (Figures S4.6a–c) are in A12.10. Two departures from the frozen code are reported in the full text: the check of the MOVER subset's null distribution in Module B was not performed by the frozen code because of a scoping error and was done separately (replicates identical); and the frozen aggregation code of Module F included 3 M0 rows in the attenuation-scale summary (0.165), the reported value excluding them being 0.057.*

#### S4.1 Additional methods

##### *Exposure-only measurement analyses in the full databases*

After version 1.1, using exposure data only, we repeated the Module A measurement-error description in all adult arterial-line surgeries in each database (first surgery per patient: MOVER 8,303 patients, 8,292 with exposure computable under all versions; VitalDB 3,325). No association with any outcome was examined; length of stay was used only to define a descriptive subset of surgeries with a stay of at least 1 day. These analyses are post hoc and descriptive (Supplement S4.3).

##### *Computational safeguards*

Analyses used R 4.6.1 with a locked package environment (renv); the analysis computer showed intermittent process crashes and occasional file-write errors unrelated to the code. Model fits in version 2.0 added a stability check to the version 1.1 failure rule: each converged fit was refitted from its estimates with a stricter convergence tolerance, and a relative change of more than 1e-6 in an exposure coefficient counted as a failure, reported separately. Long computations were run in short chunks in separate processes, with seeds fixed per replicate so results did not depend on chunking. In the simulation, every file was read back and compared after writing, processes were stopped after 30 minutes, and one chunk per scenario was rerun in a new process and required to reproduce the saved results exactly. Two changes were made after version 2.0 was registered. First, the process runner cleared the setting that authorizes real-outcome access in every child process, so the guard blocked the first Module E run before any real outcome was read. The runner was corrected to pass this authorization only to the Module E script. This correction was made after the Module H, Module I and sensitivity-model results had been produced and before any Module E result; it changed no estimand, model, population, seed or decision rule, and a permuted-outcome run with the corrected runner reproduced the earlier permuted-outcome results exactly. Second, a file telling the package manager to skip result and data folders was added during the simulation to stop start-up errors; it did not change any package, code or computation, and the per-scenario reproducibility checks continued to pass (Supplementary File 2).

#### S4.2 Version 1.1: additional results

Results of plan v1.1 (registered): Modules A–D. Summary in Table S4.0.

Full text: Supplementary File 2, A12.6.

#### S4.3 Measurement error in the full arterial-line populations

Post hoc and descriptive (exposure data only): measurement error in the full arterial-line populations (MOVER 8,292 of 8,303 patients; VitalDB 3,325). In the full databases, episodes shorter than 3 minutes accounted for 65.4% (MOVER) and 83.1% (VitalDB) of the minutes lost under D3, and 55.6% and 81.0% under D1. Summary in Table S4.0.

Full text: Supplementary File 2, A12.7.

#### S4.4 Collinearity diagnostics

Collinearity diagnostics, computed before registration of version 2.0 without outcome data: no covariate exceeded the prespecified threshold $GVIF^{(1/(2 \cdot df))} > 2.24$ (largest 1.392, log case duration, full model, VitalDB primary cohort).

Full text: Supplementary File 2, A12.8.

#### S4.5 Version 2.0: additional results

Results of plan v2.0 (registered): Modules E, F, H and I and the sensitivity models of §2.6. Summary in Table S4.0.

Full text: Supplementary File 2, A12.9.

#### S4.6 Figures of the registered modules

Figures S4.6a–c of the registered Modules E, I and F of plan v2.0.

Full text: Supplementary File 2, A12.10.

### S5. Post hoc analyses after the registered plans

After the registered plans, post hoc and exploratory analyses, each frozen before it was run, examined vasopressor use, harder outcomes (reoperation, return to the operating room, non-home discharge and a composite), the dose–response shape, and continuous minutes versus 15-minute indicators. They generated hypotheses CH2–CH3b of the present protocol and supplied its discovery-cohort reference values.

**Table S5.0. Post hoc and exploratory sets after the registered plans: summary.** Numbers are copied from the full text, which has been moved to Supplementary File 2 (A12.11–A12.15).

| Set (section) | Question | Status | Main result (from the full text) | Full text |
| --- | --- | --- | --- | --- |
| Set 1 (S5.1) | Vasopressors and robustness | Post hoc | OR per 10 minutes 1.10 (1.03–1.18) without vasopressor infusion ($n = 645$) and 1.10 (1.00–1.20) with infusion ($n = 85$); interaction $P = 0.905$; descriptive only, because stratifying on infusion selects on an event that follows hypotension | A12.11 |
| Set 2 (S5.2) | Clinical translation | Post hoc | Absolute risks and impact fractions that assume a causal association (not effects of any intervention); in the MOVER arterial-line population ($n = 320$), MAP $< 65$ for $\geq 15$ min flagged 55.6% at full resolution and 49.7% with 5-min medians (net change -5.9 percentage points; see note in S11.1) | A12.12 |
| Sets 2 and 3 (S5.3) | Harder outcomes | Post hoc (set 2) and exploratory | Non-home discharge among survivors, OR per 10 minutes 1.12 (1.05–1.21) (hospice at home counted as home; counted as non-home, as in | A12.13 |

| Set (section) | Question | Status | Main result (from the full text) | Full text |
| --- | --- | --- | --- | --- |
| | | (set 3) | Table 1 and the CH3a reference: 1.12, 1.05–1.20); composite 1.08 (1.02–1.14) (event count masked; 128 events when non-home discharge is classified as in Table 1); return to the operating room for an operative procedure (exploratory; Firth) 1.14 (1.04–1.23) (29 events); acute kidney injury below the prespecified 30 events (MOVER 17, VitalDB 25; counts only) | |
| Set 3 (S5.4) | Which minutes, and the shape of the dose-response | Exploratory | Decomposition of minutes by treatment: model 2 vs model 1, $P = 0.891$; three-segment model (15/30), OR per 10 minutes 1.18 (0.75–1.86), 0.89 (0.55–1.44) and 1.13 (1.04–1.22), equal slopes $P = 0.646$, AIC +3.13 against the linear model | A12.14 |
| Set 4 (S5.5) | Continuous minutes versus threshold indicators | Post hoc | Primary outcome, MOVER: ≥15 minutes ΔAIC +10.56 against linear minutes; adding the ≥15-minute indicator to linear minutes, likelihood-ratio $P = 0.428$ (MOVER) and 0.931 (VitalDB), and 0.147 (non-home discharge) and 0.218 (composite) | A12.15 |

*Each set was frozen before it was run; the sets generated hypotheses CH2–CH3b of the present protocol (Supplement S6 and S2.7).*

#### S5.1 Post hoc set 1: vasopressors and robustness

Post hoc set 1 (vasopressors and robustness; tag u23-real-r1). Summary in Table S5.0.

Full text: Supplementary File 2, A12.11.

#### S5.2 Post hoc set 2: clinical translation

Post hoc set 2 (clinical translation; tag u24-real-r1). Summary in Table S5.0.

Full text: Supplementary File 2, A12.12.

#### S5.3 Post hoc set 2 and exploratory set 3: harder outcomes

Post hoc set 2 and exploratory set 3 (harder outcomes; tags u24-real-r1 and u24b-real-r1). Summary in Table S5.0.

Full text: Supplementary File 2, A12.13.

#### S5.4 Exploratory set 3: which minutes, and the shape of the dose-response

Exploratory set 3 (which minutes, and the shape of the dose-response). Summary in Table S5.0.

Full text: Supplementary File 2, A12.14.

#### S5.5 Post hoc set 4: continuous minutes versus threshold indicators

Post hoc set 4 (continuous minutes versus threshold indicators; tag u24c-real-r1). Summary in Table S5.0.

Full text: Supplementary File 2, A12.15.

### S6. Earlier outcome information and patient overlap

#### S6.1 Version-control record of the post hoc sets, and the planned independent confirmation

*Historical record, written on 21 October 2026; retained verbatim.*

| Set | Plan tag (commit, time) | Code frozen (commit, time) | Real results (commit, time) |
| --- | --- | --- | --- |
| 1 Vasopressors and robustness | u23-plan-r1 (206e028, 20 Oct 13:54) | u23-prereal-freeze (087a6ac, 14:04) | u23-real-r1 (fb791fa, 14:05) |
| 2 Clinical translation and harder outcomes | u24-plan-r1 (4ab4c70, 20 Oct 20:27) | u24-prereal-freeze (61d375c, 20:44) | u24-real-r1 (8da08b3, 20:48) |
| 3 Exploratory | u24b-plan-r1 (164dc6e, 20 Oct 22:39) | u24b-prereal-freeze (6f09091, 23:04) | u24b-real-r1 (a2b4c34, 23:09) |
| 4 Continuous versus threshold | u24c-plan-r1 (21 Oct) | u24c-prereal-freeze (21 Oct) | u24c-real-r1 (21 Oct, results file 10:13) |

Times are local (UTC+8). In every set the real-outcome analysis was run twice in independent processes with identical results, and the automated verification script passed all checks.

**Planned independent confirmation.** Because the findings of sets 2–4 were generated after the main results were known, they will be tested in other MOVER patients in whom no hypotension measure has been linked to outcomes (independent patients from the same database; this is not an external validation): adults undergoing major abdominopelvic resection (gastrointestinal, urological and gynaecological procedures and HIPEC), first eligible operation per patient, with patients in the main cohort excluded by medical record number (1,690 patients in the final revision, r3, which excluded simple suprapubic or retropubic prostatectomy and fixed eight procedure groups in advance: colorectal 413, upper gastrointestinal 45, hepatopancreatobiliary 119, cystectomy 57, nephrectomy or nephroureterectomy 341, prostatectomy 79, hysterectomy 413, and exenteration, debulking or HIPEC 223). For this population only exposure and covariates have been computed (tags c0-exposure-r1, c0b-exposure-r1, c0b-exposure-r2, c0b-exposure-r3), and the confirmatory hypotheses, in a fixed testing order, will be registered before any outcome is linked to exposure. When the feasibility of exploratory set 3 was checked, overall outcome counts (in-hospital deaths, non-home discharges, reoperations and returns to the operating room, overall and by procedure group) were tabulated, without any exposure, for an earlier and overlapping definition of this population (1,966 surgeries). Thirty-three patients of the final population (all added in revision r2) had contributed outcomes to an unrelated aggregate screening of time of day (S6.2) but were never linked to any hypotension measure; a sensitivity analysis excluding them will be prespecified.

*Note.* The fixed testing order described in this historical record was replaced before registration by a gatekeeper procedure for CH1 followed by Holm's procedure, chosen by simulation (Supplement S9); see Section S10.

#### S6.2 A separate exploratory screening of time of day and postoperative outcomes

This screening concerned the time of day of surgery, not intraoperative hypotension, and computed no hypotension or vasopressor measure. It is reported here only to disclose all our analyses of these data; it could be removed from this paper or reported separately.

- **Feasibility.** MOVER shifts dates per patient, and the day of the week proved to be scrambled (weekend share of outpatient surgery 28.4%, against 28.6% expected at random); weekday, weekend and calendar-month (July) effects therefore cannot be studied. Clock time is preserved.

- **Urgency classes.** MOVER has no scheduling or emergency field. Urgency was derived from the current visit's emergency-department record, timing relative to admission and procedure names (operations: emergent 2,342; urgent 5,412; same admission but not the day of admission 12,359; elective 28,133). "Direct Admit to OR" was not used; the data suggest that it marks the elective same-day-admission pathway, which remains to be confirmed clinically.
- **Design.** All 45,811 adult operations outside the main cohort and the initially defined confirmation population were randomly split by patient into an exploration half (22,979) and a sealed half (22,832; all standardized differences below 0.025). This set included 33 patients added to the final confirmation population in a later revision (Section S6.1). The plan, exposure categories, outcomes, models and reading rules were committed before outcomes were read in the exploration half; the day of the week, being scrambled, served as a negative control.
- **Exploration half.** For emergent and urgent operations, all comparisons were inconclusive (minimal detectable ORs about 1.5–2.4). For elective operations, differences at the first start of the day were explained by case mix; emergence time differed by 1–2 minutes, which is not clinically important. The one signal was more reoperations after elective operations starting at or after 17:00 (OR 2.20, 1.28–3.78; about 18 events). None of the 22 negative-control (weekday) tests had $P < 0.05$.
- **Sealed half.** The single signal was tested once under a plan committed beforehand: OR 1.30 (0.62–2.72), $P = 0.49$, "same direction, not confirmed" (power about 22%–75% under the assumed effects: 21.8%–75.0% analytically and 23.7%–70.9% by simulation).
- **Conclusion.** No reliable effect of time of day was found; the exploration–confirmation sequence illustrates how the strongest exploratory signal shrinks in independent data.

#### S6.3 Overlap between the confirmation cohort and earlier aggregate outcome information

Facts as recorded in the registered protocol version 3.0 (Sections 2 and 9.2); the counts were also checked against the internal overlap reports (U27b and U27c).

- **U24b feasibility check (20 October 2026).** For an earlier, overlapping definition of population C (1,966 operations), outcome totals were tabulated overall and by broad procedure group (six groups), without any exposure. These 1,966 operations included 1,408 of the 1,690 index operations in the confirmation cohort; counting patients with another operation in that set, 1,421 of the 1,690 patients were included. None of the 79 prostatectomies was included.
- **Nature of this information.** These were totals by outcome and procedure group only, without any exposure. Before registration, no outcome of any individual patient was linked to any hypotension measure, apart from the masked runs (outcomes permuted across patients, nothing displayed, output deleted unopened).
- **Decisions made after these totals were known.** The event thresholds (10 and 5 events per degree of freedom) and the expectation that O2 and O3 would use the core covariate set were written after these totals were known (protocol Section 9.2).
- **Feasibility checks for a separate study of emergency and non-elective surgery (20 October 2026; overall totals, without any exposure or time-of-day breakdown).** No index operation of the confirmation cohort was in the candidate cohorts of emergency abdominal surgery; 44 patients had another operation in the name-based bowel-obstruction cohort, and the other candidate cohorts each contained fewer than 11 patients. In the population of non-elective operations, 119 patients had an operation; for 48 of them, it was the index operation.
- **Time-of-day screening (Section S6.2).** The 33 patients added in revision r2 and retained in r3 (15 in the exploration half, 18 in the sealed half) contributed outcomes only to aggregate time-of-day comparisons. They were never linked to

any hypotension measure, and a sensitivity analysis excluding them was prespecified (secondary analysis 7).

#### S7. Definitions by cohort

Each cell gives the definition or number used in the analyses and its source (section of the registered protocol version 3.0, osf.io/u49w2, or file and line of the analysis code). Numbers are exact, except that MOVER counts of 1 to 10 that describe outcomes or patient characteristics, and counts from which they could be calculated, are masked as described at the beginning of this document.

| Element | Confirmation cohort (MOVER) | Discovery cohort (MOVER) | VitalDB |
| --- | --- | --- | --- |
| **1. Data, population flow and analysis numbers** | | | |
| Data source | MOVER, Epic electronic health record and intraoperative flowsheets (University of California, Irvine); dates shifted per patient. (Source: protocol v3.0 §2) The MOVER data descriptor and website do not state whether intraoperative flowsheet pressures were reviewed or edited before storage. | As in the confirmation cohort. | VitalDB, PhysioNet version 1.0.0 (Seoul National University Hospital), as in plans v1.1 and v2.0. (Source: protocol v3.0 §2) |
| Data source: VitalDB blood-pressure tracks | — | — | Clinical tables from PhysioNet version 1.0.0; blood-pressure tracks (ART_MBP, NIBP_MBP) downloaded through the VitalDB Web API (api.vitaldb.net), as in plans v1.1 and v2.0; not checked against the tracks of the PhysioNet version. (Source: deviation log, Supplementary File 2) In the VitalDB track files as downloaded, the cuff value is repeated between measurements, so a measurement equal to the previous one cannot be told apart from the repeated value; our extraction kept one row per change of value, which merges such measurements (an upper- |

| Element | Confirmation cohort (MOVER) | Discovery cohort (MOVER) | VitalDB |
| --- | --- | --- | --- |
| | | | bound estimate of 5.7% of measurements, counting intervals of about two or three times a case's usual cycle as one or two merged measurements, and 6.3% under a model that assumes a flat distribution of differences near zero); these are estimates under different assumptions, not measured proportions or the limits of an interval. |
| Population flow (Fig. 1) | 3,940 major abdominopelvic operations (3,774 patients) → 1,690 patients (first eligible operation per patient; discovery-cohort patients excluded by record number). (Source: public code repository: `output_safe/C0b_exposure_r3.md` §2; protocol v3.0 §2) | 64,354 MOVER surgical records (39,683 patients) → 730 patients (first eligible operation per patient). (Source: public code repository: `manuscript/flow_counts.md`) | 6,388 VitalDB cases → 1,363 cases (colorectal, gastric or pancreatic cancer resection; adequate blood-pressure data). (Source: public code repository: `output_safe/vitaldb_flow_primary.csv`; protocol v3.0 §2) |
| Adequate blood-pressure data | At least 10 readings and monitored time at least 50% of the case duration (rule of the discovery cohort). Readings are the distinct times with a valid value of the source used for the case, counted within the engine window including its end, after records of that source at the same time are combined; the arterial-line condition (section 5 below) counts arterial records before they are combined. A case with no valid reading in the engine window has no computed reading count (recorded as missing, not zero) and does not meet the rule. (Source: public code repository: `R/UC0b3_exposure.R:59`; `R_exposure_engine.R:35`; protocol v3.0 §2; test cases H03, H04, H06 and H12 of U68, Supplement S2.8) | As in the confirmation cohort. | At least 10 per-minute values of the selected source and monitored time at least 50% of the anesthesia window. (Source: public code repository: `U3b_vitaldb_cohort_r2.R:115`; protocol v3.0 §2) |
| Analysis | 1,690 in Modules M, L and | 730 (complete on the full | 1,363 in Module M; 1,326 with |

| Element | Confirmation cohort (MOVER) | Discovery cohort (MOVER) | VitalDB |
| --- | --- | --- | --- |
| numbers: all patients | C1; the coding rules leave no missing covariate values. (Source: protocol v3.0 §4 Covariates) | covariate set of the discovery analysis). (Source: public code repository: `R/U28_data.R:25`) | complete covariates in the adjusted models of Module L. The 37 excluded cases lacked ASA class (13), chronic kidney disease (35) or anemia (31) (a case can lack several). Of 1,363 VitalDB cases, 1,326 were included in the adjusted analysis. Thirteen lacked ASA class, and 24 others lacked chronic kidney disease or anemia data required by the complete-case filter, although neither variable was included in the regression model. (Source: public code repository: `U12_lib.R:58`) |
| Analysis numbers: arterial-line cases | 534 (31.6%). (Source: protocol v3.0 §2) | 320. (Source: protocol v3.0 §2) | 745 in Module M. Of these, 738 were complete on the Module A covariates of plan v1.1 (ASA class missing in 7); this is the number written in the protocol. The complete-case selection of Module L used the full covariate set of plan v1.1, on which a further 13 lacked chronic kidney disease or anemia, leaving 725 for the secondary contrast (deviation D-U29-4). The latter two variables were not included in the regression model. (Source: protocol v3.0 §2 and §6 (registration copy, pages 4 and 16); public code repository: `U12_lib.R:58`) |
| Analysis numbers: outcomes | O1 1,690; O2 1,680–1,689 (survivors; fewer than 11 deaths excluded); O3 1,690; O4 1,690. (Source: event count, Supplement S10.1 (tag c1-eventcount-r1)) | O1 only in this study (Module L, post hoc). | O1 only (Module L, post hoc). |
| **2. Engine window** | | | |
| Start and end | Operating-room entry to exit (IN_OR_DTTM, OUT_OR_DTTM); when either is missing, anesthesia start to stop (AN_START_DATETIME, AN_STOP_DATETIME). A window whose end is not after its start is undefined. (Source: public code | As in the confirmation cohort (the same rule, written in the discovery-cohort code). (Source: public code repository: `03_intraop_bp_exposure.R:125–128`) | Anesthesia start to end (anestart, aneend); VitalDB has no operating-room times. (Source: public code repository: `U12_lib.R:50`; protocol v3.0 §2) |

| Element | Confirmation cohort (MOVER) | Discovery cohort (MOVER) | VitalDB |
| --- | --- | --- | --- |
| | repository: `R/UC0_lib.R:86–88`; protocol v3.0 §3) | | |
| **3. Specification window** | | | |
| Start | First valid reading of either source at or after the later of anesthesia start and patient in room; if one of the two is missing, the other is used; if both are missing, the window is undefined and the case is left out of the specification-side comparisons and counted. Data-capture start is not available. (Source: public code repository: `R/U28_lib_m.R:49`; `R/U28_lib_m.R:38`; protocol v3.0 §3) | As in the confirmation cohort. | First valid per-minute value of either source at or after the later of anesthesia start and recording start (casestart). (Source: public code repository: `R/U28_lib_m.R:52`; `R/U28_lib_m.R:38`; protocol v3.0 §3) |
| End | Patient out of room; anesthesia end when that time is missing. (Source: public code repository: `R/U28_lib_m.R:45–50`; protocol v3.0 §3) | As in the confirmation cohort. | Recording end (caseend). (Source: public code repository: `R/U28_lib_m.R:52`; protocol v3.0 §3) |
| **4. Blood-pressure processing** | | | |
| Readings and artifacts | MAP recorded directly or computed from systolic and diastolic pressure; values outside 20–200 mmHg removed, separately for each source. (Source: public code repository: `R/U28_lib_m.R:15`; `R/U28_lib_m.R:27`; protocol v3.0 §5 step 1) | As in the confirmation cohort. | Native arterial and cuff mean pressures; values outside 20–200 mmHg removed. (Source: public code repository: `R/U28_lib_m.R:31`; protocol v3.0 §5 step 1) |
| One value per source per time point | Engine: exact timestamps kept; readings of one source at the same time combined (the directly recorded MAP when present, then the median). Specification: after the window is located on exact timestamps, each | As in the confirmation cohort. | Each minute takes the median of the valid values of that source (engine and specification alike). (Source: public code repository: `U12_lib.R:51`; `R/U28_lib_m.R:31`; protocol v3.0 §5 step 3) |

| Element | Confirmation cohort (MOVER) | Discovery cohort (MOVER) | VitalDB |
| --- | --- | --- | --- |
| | timestamp is assigned to the minute in which it falls (rounded down), then combined in the same way. (Source: public code repository: `R_exposure_engine.R:27`; `R/U28_lib_m.R:67`; `R/U28_lib_m.R:68`; protocol v3.0 §5 step 3) | | |
| Source rule | Engine: the invasive source for the whole case when the arterial-line condition is met, otherwise the cuff. Specification: in each minute with both sources, the higher value; sources are combined before carry-forward (the other order is a sensitivity analysis). (Source: public code repository: `R_exposure_engine.R:21–22`; `R/U28_lib_m.R:93`; protocol v3.0 §3, §5 step 5) | As in the confirmation cohort. | As in the confirmation cohort. |
| Carry-forward and counting | Each value is carried forward until the earliest of the next value, the limit (engine 15 minutes; specification 5 minutes) or the window end; time beyond the limit is uncovered; values before the window start are not carried into it. H and U are then counted (section 8 below). (Source: public code repository: `R_exposure_engine.R:33`; `R/U28_lib_m.R:97`; `R/U28_lib_m.R:17`; protocol v3.0 §3, §5 steps 6–7) | As in the confirmation cohort. | As in the confirmation cohort. |
| Five-minute medians (processing experiment) | Arterial-line cases only; the arterial series alone is replaced (cuff values unchanged). A 5-minute window is valid if the arterial series is observed for at least 240 seconds of it (observed time from the interval engine of Module | As in the confirmation cohort. | As in MOVER, applied to the per-minute arterial series. (Source: public code repository: `R/U28_lib_m.R:74`; protocol v3.0 §5 step 4) |

| Element | Confirmation cohort (MOVER) | Discovery cohort (MOVER) | VitalDB |
| --- | --- | --- | --- |
| | A in plan v1.1, each reading extending at most 120 seconds) and has at least one reading; each valid median covers only its own window and is not carried forward. Five window starts (0–4 minutes); the grid starts at the window start, rounded down to the minute on the specification side. In each minute, the higher of the valid median and any cuff value recorded in that minute is used. A cuff value is carried forward under the usual 5-minute rule only when it is the value used in its minute (a cuff value equal to the median counts as used; the protocol does not address equal values, and this convention was written in the U42 correction plan before the correction), and carry-forward stops at the next minute covered by a median or with a recorded value; a cuff value lower than the median of its window is therefore not carried, whereas a higher one recorded in the last minute of a valid window is carried into a following invalid window (U42 correction; test cases of U68b, Supplement S2.8). (Source: public code repository: `R/U28_lib_m.R:19`; `R/U28_lib_m.R:21`; `R/U28_lib_m.R:74`; `R/U28_lib_m.R:163`; `R/U28_lib_m.R:105`; protocol v3.0 §5 step 4) | | |
| **5. Arterial-line cases** | | | |
| Definition | At least 10 arterial records within the window with | As in the confirmation cohort (counting distinct | Cases of the primary population with at least 10 arterial per- |

| Element | Confirmation cohort (MOVER) | Discovery cohort (MOVER) | VitalDB |
| --- | --- | --- | --- |
| | MAP of 20–200 mmHg, counted before records with the same timestamp are combined (the engine's condition for using the invasive source). (Source: public code repository: `R_exposure_engine.R:21–22`; `R/U28_lib_m.R:162`; protocol v3.0 §2) | timestamps instead gives the same 320 cases). (Source: protocol v3.0 §2) | minute values within the anesthesia window (the Module A population of plan v1.1). (Source: protocol v3.0 §2) |
| **6. Outcomes** | | | |
| O1: postoperative stay | From leaving the operating room (OUT_OR_DTTM) to hospital discharge (HOSP_DISCH_TIME); missing if the discharge time is missing or earlier than leaving the operating room. In-hospital death: discharge disposition Expired. (Source: public code repository: `R/U28_data.R:46`; `R/U28_data.R:48`; protocol v3.0 §4 Outcomes) | As in the confirmation cohort. (Source: public code repository: `04_outcomes_covariates.R:240–249`) | From operation end (opend) to discharge (dis); missing if negative; in-hospital death from death_inhosp. (Source: public code repository: `R/U28_data.R:60`; `U_vitaldb_prep.R:35–40`) |
| O1: 75th percentile and event | 75th percentile of postoperative stay within each of the eight procedure groups of the cohort, by R's default quantile algorithm (type 7) among patients with a computable stay, deaths included. Event: stay strictly greater than the percentile (a stay equal to it is not an event), or in-hospital death. A patient with an uncomputable stay counts as an event if they died and is otherwise excluded (0 and 0 patients). (Source: public code repository: `R/U28_lib_c1.R:9`; `R/U28_lib_c1.R:45`; `R/U28_lib_c1.R:46`; protocol v3.0 §4 Outcomes) | As in the confirmation cohort, but by procedure type within the 730 patients, with types of fewer than 30 patients combined; no patient had an uncomputable stay. Recomputed by the version 3.0 code and checked case by case against the discovery-cohort outcome. (Source: public code repository: `R/U28_data.R:52`; `R/U28_data.R:54`; `R/U28_l.R:16`) | As in MOVER, by procedure group (colorectal, gastric, pancreatic; groups of fewer than 30 patients combined) within the 1,363 cases of the primary population, deaths included; the primary outcome of plan v1.1, checked case by case. (Source: public code repository: `R/U28_data.R:63`; `U_vitaldb_prep.R:35–40`; `R/U28_l.R:20`) |
| O1: interpretation | The percentile is computed within each database and procedure group, so O1 is | As in the confirmation cohort. | As in the confirmation cohort. |

| Element | Confirmation cohort (MOVER) | Discovery cohort (MOVER) | VitalDB |
| --- | --- | --- | --- |
| | prolonged stay relative to comparable patients of the same database, not a common absolute length of stay. | | |
| O2–O4 | O2: discharge disposition not beginning with Home, among survivors with a recorded disposition. O3: return to the operating room for a surgical procedure during the index admission (name rules of U24b H2c; missing when the stay is uncomputable). O4: in-hospital death, O2 or O3; an event if any component is an event, a non-event only if all three are known non-events, and otherwise missing (none in the confirmation cohort). (Source: public code repository: `R/U28_lib_c1.R:47–49`; protocol v3.0 §4 Outcomes) | Used only for the discovery-cohort reference values of the protocol (post hoc analogues). | Not available. |
| **7. Covariate sets** | | | |
| Sets and use | Full set (19 degrees of freedom): age, sex, ASA class (1–2, 3, 4–5), eight procedure groups, approach, log case duration, hypertension, diabetes, chronic kidney disease, anemia, any malignancy, non-elective status; used for O1 (CH1, CH2). Core set (8 degrees of freedom): age, ASA class, log case duration, approach, four broad procedure groups; used for O2 and O4 (45–199 events), for the exploratory O3 estimate and in Module L. (Source: public code repository: `R/U28_lib_c1.R:64–65`; protocol v3.0 §4 Covariates, §4 Adjustment sets, §6) | Reference values: discovery-cohort models with the corresponding sets (protocol table). Module L: age, ASA class, log case duration and approach (the core-set analogue). (Source: protocol v3.0 §4, §6; public code repository: `R/U28_l.R:18`) | Module L: age, ASA class, procedure group, approach and log case duration (the Module A covariates of plan v1.1); complete cases on the full covariate set of plan v1.1 (adds sex, hypertension, diabetes, chronic kidney disease and anemia). (Source: protocol v3.0 §6; public code repository: `R/U28_l.R:22`; `U12_lib.R:12`; `U12_lib.R:58`) |

| Element | Confirmation cohort (MOVER) | Discovery cohort (MOVER) | VitalDB |
| --- | --- | --- | --- |
| Complete cases | All 1,690. | All 730. | 1,326 of 1,363 (primary contrast); 725 of 745 (secondary contrast). |
| Any malignancy and non-elective status (Table 1) | Any malignancy: a malignant diagnosis code (ICD-9 140–208 or ICD-10 C00–C96) or diagnosis name (malignant, carcinoma, cancer, sarcoma, lymphoma, leukemia, myeloma, melanoma or neoplasm debulking; names with history of, family history, benign, in situ, uncertain, screening, hypertens or increased cancer syndrome excluded) in the index visit or any diagnosis record of the patient: 830 patients (49.1%). Non-elective: an emergency-department vital-signs record in the 24 hours before operating-room entry, or patient class Inpatient Admission with admission 0–24 hours before operating-room entry: 48 patients (2.8%). Both are covariates of the full set. (Source: protocol v3.0 Appendix A.4 and A.5; public code repository: `R/UC0b_lib.R:42–44`, `R/UC0b3_lib.R:47` and `R/UC0b3_exposure.R:71–75`; Supplement S8.10) | All 730 patients had a gastrointestinal malignancy by selection (Supplement S8.2). Non-elective status was not derived, because emergency-department records were extracted only for the candidate operations of the confirmation cohort. | Non-elective: the recorded emergency-operation flag (emop = 1), 81 cases (5.9%), none missing (Source: VitalDB clinical data, field emop). Malignancy: no corresponding variable. |
| **8. H, U and indeterminate cases** | | | |
| Definitions | H: minutes with MAP below 65 mmHg under the rules in use. U: minutes within the measure window not covered by any valid value after carry-forward, counted once.<br>Boundary >15 minutes: flagged regardless of the gaps if $H > 15$; not flagged regardless if $H + U \leq 15$; otherwise indeterminate | As in the confirmation cohort. | As in the confirmation cohort. |

| Element | Confirmation cohort (MOVER) | Discovery cohort (MOVER) | VitalDB |
| --- | --- | --- | --- |
| | (≥15 minutes: $H \geq 15$ and $H + U < 15$). H to $H + U$ is not a bound on physiological hypotension and not a confidence interval; U may include time left uncovered because a source rule discards available cuff readings. (Source: public code repository: `R/U28_lib_m.R:143`; `R/U28_lib_m.R:151`; `R/U28_lib_m.R:153`; protocol v3.0 §5 item 4) | | |

**Former footnote of Table 1.** In an earlier revision the footnote of Table 1 was shortened for the journal format; its full text is kept here (spelling as in the rest of this file).

- Values are n (%) or median (interquartile range). Percentages use all patients of the cohort as denominator unless stated. — not available or not applicable in that cohort.
- Confirmation cohort: population C of the registered protocol (osf.io/u49w2). Discovery cohort: R0, the 730 patients of the locally committed protocol. VitalDB: primary population of the registered supplementary plan v1.1 (osf.io/4dp58); 1,326 of 1,363 patients had complete covariates and were used in adjusted models.
- Procedure groups are shown as broad groups; the detailed groups of each cohort's own analysis (eight in the confirmation cohort, five in the discovery cohort and three in VitalDB) are given in Supplement S8.
- Case duration: operating-room time (entry to exit, anesthesia times when missing) in MOVER; anesthesia time in VitalDB. Arterial line: at least 10 valid arterial records (the engine's condition for the invasive source). Cumulative minutes with MAP <65 mmHg: research engine, operating-room window, 15-minute carry-forward.
- Sex: as recorded in each database (the SEX field of the MOVER patient information; the sex field of the VitalDB clinical data).

- Hypertension and diabetes: coded from diagnoses in MOVER, and taken from the preoperative fields preop_htn and preop_dm in VitalDB, so the definitions differ between databases. Chronic kidney disease and anemia: coded from diagnoses in MOVER; not shown for VitalDB, where they were defined from preoperative laboratory values (eGFR <60 mL/min/1.73 $m^2$; hemoglobin <13 g/dL in men and <12 g/dL in women) and used only to select complete cases.
- Outcomes (totals only, not by exposure). O1: postoperative stay above the 75th percentile of the procedure group, or in-hospital death; in the discovery cohort this is the primary outcome of its local protocol (procedure types with fewer than 30 cases combined), and in VitalDB the primary outcome of plan v1.1. O2: discharge other than home among survivors with a recorded disposition (discovery cohort: its own classification). O3: return to the operating room for a surgical procedure during the index admission. O4: death, O2 or O3.
- Postoperative length of stay (added post hoc for STROBE item 14(c)): days from leaving the operating room to hospital discharge in MOVER, and from the end of surgery (opend) to discharge in VitalDB, the same start points as O1; median (interquartile range) among patients discharged alive with a calculable stay (confirmation cohort 1,680–1,689, discovery cohort 720–729, VitalDB 1,355). In-hospital deaths are counted separately.
- Missing values: confirmation cohort none; discovery cohort none; VitalDB: 37 cases lacked ASA class (13), chronic kidney disease (35) or anemia (31) (a case can lack several).

#### S8. Codes, procedure names, data checks, and detailed procedure groups

In the registered protocol version 3.0 (osf.io/u49w2), Appendix A gives the confirmation cohort's procedure-name rules, matched names, procedure-group mappings, definition of non-elective status and reviewed malignancy names; Appendix B gives the O3 exclusion patterns. The rules below are those of the discovery cohort.

All rules below are copied verbatim from the analysis code (repository files and line numbers given). Matching is case-insensitive unless stated; diagnosis codes are compared after removing punctuation (e.g. 585.6 becomes 5856). Comments in the code are in Chinese.

#### S8.1 Major gastrointestinal resections (procedure name; public code repository: 02_feasibility.R, lines 40-51)

Groups are assigned in the listed order (esophagus before stomach, because esophagogastrectomy also contains 'gastrectomy'). Names matching the exclusion pattern (bariatric procedures, stoma closures) are not assigned.

```r
proc_groups <- list(
  "Oesophageal" = "esophagectomy|esophagogastrectomy|ivor lewis|mckeown",
  "Gastric"     = "gastrectomy",
  "Pancreatic"  = "pancreaticoduodenectomy|whipple|pancreatectomy",
  "Hepatobiliary" = "hepatectomy|hepatic lobectomy|liver resection|radical cholecystectomy|bile duct excision",
  "Colorectal"  = "colectomy|sigmoidectomy|low anterior|abdominoperineal|proctectomy|proctocolectomy|rectal resection|resection, (colon|rectum|rectosigmoid)"
)
# exclude bariatric surgery, stoma reversal and other operations that are not curative cancer resections
proc_excl <- "sleeve|bariatric|gastric bypass|roux-en-y gastric|closure, (ileostomy|colostomy)|takedown"
pn <- tolower(info[[c_proc]])
info[, proc_group := NA_character_]
for (g in names(proc_groups)) info[is.na(proc_group) & grepl(proc_groups[[g]], pn) & !grepl(proc_excl, pn), proc_group := g]
```

#### S8.2 Gastrointestinal malignancy (public code repository: 02_feasibility.R, lines 61-66 and 91)

A surgery was a candidate if a matching diagnosis was recorded at the index visit (by case) or anywhere in the patient's visit or past-history records (by patient). ICD-10 C15-C26; ICD-9 150-157 and 159 (158, retroperitoneum, excluded).

```r
gi_icd10 <- "^C(1[5-9]|2[0-6])"            # C15-C26 malignant neoplasms of digestive organs
gi_icd9  <- "^15[0-79]"                     # ICD-9 150-157, 159 (excluding 158, retroperitoneum)
gi_name  <- paste0("malignant neoplasm.*(esoph|stomach|gastr|small intestine|duoden|colon|cecum|rect|sigmoid|anus|anal|liver|hepat|bile|biliary|gallbladder|pancrea|ampulla|appendix)",
                   "|hepatocellular carcinoma|cholangiocarcinoma",
                   "|(adenocarcinoma|carcinoma|cancer) of (the )?(esoph|stomach|colon|rect|anus|liver|pancrea)")
gi_excl  <- "secondary|history of|family history|metasta.* to|benign|carcinoma in situ|neoplasm of uncertain"
  hit <- (grepl(gi_icd10, code) | grepl(gi_icd9, code) | grepl(gi_name, nm)) & !grepl(gi_excl, nm)
```

#### S8.3 Comorbidities and dialysis / end-stage renal disease (public code repository: 04_outcomes_covariates.R, lines 66 and 75-111)

A condition was present if any record in the index-visit diagnoses (by case) or past-history table (by patient, undated) matched the code pattern or the name pattern, and the name did not match the exclusion pattern or 'family history'. Dialysis / end-stage renal disease (esrd) was used as an exclusion criterion; heart failure (hf) was reported descriptively only.

```r
  x[, code := toupper(gsub("[^A-Za-z0-9]", "", diagnosis_code))]
# codes in the form without the decimal point (585.6 -> 5856); ICD-10 codes begin with a letter and cannot clash with numeric ICD-9 codes
```

```r
dx_def <- list(
  esrd = list(
    code = "^5856|^V4511|^V56|^N186|^Z992|^Z49",
    name = "end stage renal|end-stage renal|\\besrd\\b|dialysis status|
dependence on (renal )?dialysis|hemodialysis|peritoneal dialysis|encoun
ter for dialysis|renal dialysis",
    excl = "injur|accident|collision|occupant|rider|pedestrian|cyclist|
without"),
  htn = list(
    code = "^40[1-5]|^I1[0-35]",
    name = "hypertension|hypertensive",
    excl = "pulmonary hypert|portal hypert|intracranial hypert|ocular h
ypert|gestational|pregnan|preeclampsia|white coat|without hypertension
"),
  dm = list(
    code = "^250|^E0[89]|^E1[013]",
    name = "diabet",
    excl = "insipidus|prediabet|pre-diabet|gestational|without diabet|b
orderline|screening"),
  ckd = list(
    code = "^585|^403[019]1|^404[019][23]|^N18|^I1[23]",
    name = "chronic kidney disease|chronic renal (failure|insufficiency
|disease)|\\bckd\\b|end stage renal|end-stage renal|\\besrd\\b",
    excl = "without chronic kidney"),
  hf = list(
    code = "^428|^402[019]1|^404[019][13]|^I50|^I110|^I13[02]",
    name = "heart failure|cardiac failure",
    excl = "without heart failure"),
  # anaemia: substitute variable when preoperative haemoglobin coverage
 is insufficient (protocol change 3)
  anemia = list(
    code = "^28[0-5]|^D5[0-9]|^D6[0-4]",
    name = "anemia|anaemia",
```

```r
    excl = "trait|without anemia|screening")
)
dx_hit <- function(x, def) {
  (grepl(def$code, x$code) | grepl(def$name, x$nm)) & !grepl(def$excl, x$nm) &
    !grepl("family history|\\bfh\\b", x$nm)
}
for (k in names(dx_def)) {
  ids_log <- unique(dx_v[dx_hit(dx_v, dx_def[[k]])]$log_id)
  ids_mrn <- unique(dx_h[dx_hit(dx_h, dx_def[[k]])]$mrn)
  d[, (paste0("dx_", k)) := as.integer(LOG_ID %in% ids_log | MRN %in% ids_mrn)]
}
```

#### S8.4 Surgical approach and emergent procedures (public code repository: 04_outcomes_covariates.R, lines 305-306; pn = upper-case procedure name)

```r
a[, mis := as.integer(grepl("LAPAROSCOP|ROBOT", pn) & !grepl("LAPAROTOMY", pn))]
a[, emergent := as.integer(grepl("EMERGENT", pn))]
```

#### S8.5 Neuraxial anesthesia or epidural catheter (post hoc; public code repository: 05c_posthoc2.R, lines 67-76)

Primary anesthesia type Epidural, Spinal, or Regional, or an epidural-type catheter in the lines-and-drains table placed between 7 days before operating-room entry and operating-room exit. 'Regional' and 'EPIDURAL/NERVE CATHETER' may include peripheral nerve blocks.

```r
epi <- lda[grepl("EPIDURAL", flo_meas_name, ignore.case = TRUE) | grepl("Epidural", Line_Group_Name, ignore.case = TRUE)]
w("  -- categories of epidural-type LDA records (flo_meas_name × Line_Group_Name)")
w(table_text(safe_freq(paste(epi$flo_meas_name, "|", epi$Line_Group_Name))))
```

```r
epi[, t := parse_dt(placement_instant, "placement_instant")]
epi <- merge(epi, m[, .(MRN, LOG_ID, in_or, out_or)], by = "MRN")
w("Epidural-type records with missing placement time: ", cnt_pct(sum(is.na(epi$t)), nrow(epi)), " (rows)")
epi_ok <- epi[t >= in_or - 7 * 86400 & t <= out_or, unique(LOG_ID)]   # placed from 7 days before room entry until room exit
m[, neur_anes := as.integer(anes %in% c("Epidural", "Spinal", "Regional"))]
m[, neur_lda := as.integer(LOG_ID %in% epi_ok)]
m[, neuraxial := as.integer(neur_anes == 1 | neur_lda == 1)]
```

*Procedure names matched by the rules (all 35 reviewed; pre-submission review)*

All names below were reviewed individually and denote resections of the target organs; none denotes a bypass, stoma closure, biopsy, or exploration without resection.

| Group | Procedure name (as recorded) |
| --- | --- |
| Colorectal | RESECTION, RECTUM, LOW ANTERIOR, ROBOT-ASSISTED |
| Colorectal | COLECTOMY, SIGMOID, LAPAROSCOPY-ASSISTED |
| Colorectal | HEMICOLECTOMY, RIGHT, LAPAROSCOPIC |
| Colorectal | COLECTOMY, RIGHT, PARTIAL, LAPAROSCOPIC, WITH TERMINAL ILEUM REMOVAL AND ILEOCOLOSTOMY |
| Colorectal | RESECTION, ABDOMINOPERINEAL, ROBOT-ASSISTED |
| Colorectal | RESECTION, RECTUM, LOW ANTERIOR, LAPAROSCOPIC |
| Colorectal | COLECTOMY, LEFT, LAPAROSCOPY-ASSISTED |
| Colorectal | RESECTION, RECTUM, LOW ANTERIOR |
| Colorectal | ILEOCOLECTOMY, LAPAROSCOPIC ASSISTED |
| Colorectal | PROCTOCOLECTOMY, TOTAL, LAPAROSCOPIC, ROBOT-ASSISTED |
| Colorectal | COLECTOMY, PARTIAL, LAPAROSCOPIC, WITH END COLOSTOMY CREATION |
| Colorectal | COLECTOMY |
| Colorectal | COLECTOMY, SUBTOTAL, LAPAROSCOPIC-ASSISTED |
| Colorectal | HEMICOLECTOMY, RIGHT |
| Colorectal | HEMICOLECTOMY, LEFT |
| Colorectal | COLECTOMY, TOTAL, ABDOMINAL, WITH ILEOSTOMY OR ILEOPROCTOSTOMY CREATION, WITHOUT PROCTECTOMY |
| Colorectal | PROCTOCOLECTOMY |
| Colorectal | COLECTOMY, ABDOMINAL, TOTAL, WITH ILEOSTOMY OR ILEOPROCTOSTOMY |
| Colorectal | COLECTOMY, RIGHT, LAPAROSCOPIC |
| Colorectal | RESECTION, COLON, LOW ANTERIOR |
| Colorectal | PROCTOCOLECTOMY, TOTAL, LAPAROSCOPY-ASSISTED |
| Hepatobiliary | LAPAROSCOPY, DIAGNOSTIC, WITH EXPLORATORY LAPAROTOMY AND LIVER RESECTION |

| Group | Procedure name (as recorded) |
| --- | --- |
| Hepatobiliary | LAPAROSCOPY, EXPLORATORY, WITH LIVER RESECTION |
| Gastric | GASTRECTOMY, SUBTOTAL, LAPAROSCOPIC |
| Gastric | GASTRECTOMY, LAPAROSCOPIC |
| Gastric | GASTRECTOMY, TOTAL |
| Gastric | GASTRECTOMY, PARTIAL, LAPAROSCOPIC |
| Pancreatic | WHIPPLE PROCEDURE, LAPAROSCOPIC |
| Pancreatic | WHIPPLE PROCEDURE |
| Pancreatic | PANCREATECTOMY, DISTAL, SUBTOTAL, WITH SPLENECTOMY |
| Pancreatic | PANCREATECTOMY, WHIPPLE, WITH INTRAOPERATIVE RADIATION THERAPY |
| Esophageal | ESOPHAGECTOMY, PARTIAL, LAPAROSCOPIC |
| Esophageal | ESOPHAGECTOMY, LAPAROSCOPIC |
| Esophageal | ESOPHAGECTOMY |
| Esophageal | ESOPHAGOGASTRECTOMY |

#### S8.6 Worked examples of the exposure calculation (synthetic series; no patient data)

The three series below are taken from the unit tests of the exposure engine (public code repository: tests/test_exposure_engine.R). The results were computed with the analysis settings (carry-forward cap 15 minutes; artifact range 20–200 mmHg; invasive arterial readings used for the whole surgery only when at least 10 arterial records are available) and can be checked by hand. Times are minutes after operating-room entry; each reading represents the interval until the next reading, for at most 15 minutes, and never beyond operating-room exit.

**Example 1: regular readings and the 15-minute cap.** Window 0–60 minutes; non-invasive cuff MAP 70 at 0, 60 at 10, 50 at 20 and 80 at 30 minutes.

| Interval (min) | MAP (mmHg) | Minutes | Below 65 | Below 55 | Area below 65 (mmHg·min) |
| --- | --- | --- | --- | --- | --- |
| 0–10 | 70 | 10 | 0 | 0 | 0 |
| 10–20 | 60 | 10 | 10 | 0 | $(65 - 60) \times 10 = 50$ |
| 20–30 | 50 | 10 | 10 | 10 | $(65 - 50) \times 10 = 150$ |
| 30–45 | 80 | 15 (cap) | 0 | 0 | 0 |
| 45–60 | — | not monitored | — | — | — |
| Total | | 45 | 20 | 10 | 200 |

Cumulative MAP $< 65 = 20$ minutes; MAP $< 55 = 10$ minutes; AUC65 $= 200$ mmHg·min; TWA65 $= 200 / 45 = 4.44$ mmHg.

**Example 2: a monitoring gap longer than the cap.** Window 0–50 minutes; cuff MAP 60 at 0 and 60 at 40 minutes. The reading at 0 minutes covers 0–15 minutes (cap); the 25 minutes from 15 to 40 are a gap and count neither as hypotension nor as normotension; the reading at 40 minutes covers 40–50 minutes (window end). Monitored time = 15 + 10 = 25 minutes; cumulative MAP < 65 = 25 minutes; AUC65 = 5 × 25 = 125 mmHg·min; TWA65 = 5.0 mmHg. Without the cap (carrying the reading at 0 minutes forward to 40 minutes) the result would have been 50 minutes.

**Example 3: arterial and cuff readings in the same surgery.** Window 0–30 minutes; cuff MAP 80 at 0 and 20 minutes; arterial MAP 50 at 10, 11 and 12 minutes.

- (a) Only 3 arterial records are available (fewer than 10), so the cuff is the data source for the whole surgery and the arterial readings are not used: the cuff reading at 0 covers 0–15 minutes (cap), 15–20 minutes are unmonitored, and the reading at 20 covers 20–30 minutes. Monitored time 25 minutes; cumulative MAP < 65 = 0 minutes.
- (b) The same surgery with 10 arterial MAP records of 50 mmHg at 10, 11, …, 19 minutes: the arterial line becomes the data source and the cuff readings are not used. Readings at 10–18 each cover 1 minute (9 minutes) and the reading at 19 covers 19–30 minutes (window end, within the cap; 11 minutes). Monitored time 20 minutes; cumulative MAP < 65 = 20 minutes; MAP < 55 = 20 minutes; AUC65 = 15 × 20 = 300 mmHg·min; TWA65 = 15.0 mmHg.

All four results were reproduced by the exposure engine (public code repository: R_exposure_engine.R::bp_metrics with its default settings).

#### S8.7 Data-completeness audit

Coverage (proportion of surgeries with the variable available) in the audit cohort: 735 surgeries in adults with adequate intraoperative blood-pressure data, earliest surgery per patient, before exclusion of 5 patients with dialysis or end-stage renal disease. Values are from the audit script (public code repository: 04a_data_audit.R). Where fewer than 11 surgeries lacked a variable, the audit reported only a lower bound, shown as "≥". The audit was performed before any exposure-outcome association was examined, and the ≥90% coverage rule for the primary model was applied to these values.

| Variable | Coverage | ≥90% |
| --- | --- | --- |
| Postoperative length of stay (discharge minus operating-room exit, ≥0) | ≥98% | Yes |
| Discharge disposition (in-hospital death, non-home discharge) | ≥98% | Yes |
| Creatinine within 30 days before surgery (acute kidney injury baseline; eGFR) | 17.0% | No |
| Creatinine within 365 days before surgery | 21.9% | No |
| Creatinine within 48 hours after surgery | 97.3% | Yes |
| Creatinine within 7 days after surgery | 97.4% | Yes |
| Age | ≥98% | Yes |
| Sex | ≥98% | Yes |
| Height | 76.9% | No |
| Weight | 97.8% | Yes |
| BMI (height and weight both available) | 76.6% | No |
| ASA physical status | ≥98% | Yes |
| Hemoglobin within 30 days before surgery | 17.0% | No |
| Any diagnosis record at the index visit | 89.1% | No |
| Any past-history diagnosis record | ≥98% | Yes |
| Any diagnosis record (index visit or past history) | ≥98% | Yes |
| Procedure type | ≥98% | Yes |
| Surgical approach (procedure name) | ≥98% | Yes |
| Case duration | ≥98% | Yes |
| Year of surgery [a] | ≥98% | — (removed; see note) |
| Preoperative MAP (≥1 PRE-OP reading within 24 hours before entry) | 96.2% | Yes |
| Preoperative MAP (≥3 readings) | 75.1% | No |
| Arterial-line monitoring selected for the exposure | 43.9% | — (descriptive) |
| Any laboratory result within 30 days before surgery | 55.1% | No |
| Any laboratory result after surgery (7 days) | ≥98% | Yes |
| Any medication record within 30 days before surgery | ≥98% | Yes |
| Any intraoperative medication record | ≥98% | Yes |
| Intraoperative vasopressor record | 81.8% | — (absence may mean not given) |

Coverage of the variables in the final primary model (after exclusion of 5 patients; n = 730) was 100%.

Acute kidney injury was not among the outcomes of the registered confirmation protocol (version 3.0), because baseline creatinine within 30 days before surgery was available for 17.0% of surgeries in this audit and patients without a baseline value cannot be treated as event-free; it was therefore not evaluated in the confirmation cohort. In the discovery cohort it was an exploratory outcome (S3.5), and post hoc counts for the discovery cohort and VitalDB are summarized in Table S5.0.

[a] MOVER shifts all dates by a random number of days per patient, so the year derived from the released timestamps has no calendar meaning. Year of surgery was originally a covariate in the primary model; it was removed from all models during pre-submission review (Supplementary File 2). The audit script also stratified coverage by this shifted year; those values cannot be interpreted as a calendar trend and are not reported.

#### S8.8 Variable sources and handling of missing or unknown values

Added during pre-submission review. Rules are copied from the analysis code (public code repository: 04_outcomes_covariates.R, 03_intraop_bp_exposure.R); MOVER tables are from the Epic portion of the database.

| Variable | Source table and field | Identification rule | Unknown or missing values | Likely misclassification and its direction |
| --- | --- | --- | --- | --- |
| Age | patient_information.BIRTH_DATE (contains age in years) | Numeric value | None missing in the cohort | Minimal |
| Sex | patient_information.SEX | "Female" / "Male" | None missing in the cohort | Minimal |
| ASA physical status | patient_information.ASA_RATING_C | 1-2, 3, 4-5; code 6 (brain dead) set to missing | None missing in the cohort | Assigned by the anesthetist; no emergency ("E") modifier is available |
| Procedure type | patient_information.PRIMARY_PROCEDURE_NM | Name matching (colorectal, gastric, pancreatic, esophageal, hepatobiliary); all 35 matched names reviewed (S8) | — | Primary procedure only; combined procedures classified by the matching rule checked earlier (esophageal before gastric) |

| Variable | Source table and field | Identification rule | Unknown or missing values | Likely misclassification and its direction |
| --- | --- | --- | --- | --- |
| Approach | PRIMARY_PROCEDURE_NM | "LAPAROTOMY" → open; otherwise "LAPAROSCOP" or "ROBOT" → minimally invasive; otherwise open | — | Conversions to open surgery are not captured (classified as minimally invasive) |
| Case duration | patient_information.IN_OR_DTTM, OUT_OR_DTTM (anesthesia start/stop if missing) | Minutes, log-transformed | None missing in the cohort | Proxy for complexity; may be partly affected by hypotension (see Methods) |
| Hypertension, diabetes, chronic kidney disease, anemia | patient_visit (index visit, by LOG_ID) and patient_history (undated, by MRN): diagnosis_code, dx_name | ICD-9/ICD-10 codes or diagnosis names (codes in S8); family history excluded | No record = condition absent; therefore never missing | Almost all diagnoses came only from the undated past-history table (e.g., 130 of 138 with hypertension), which may include resolved conditions or diagnoses recorded after surgery (false positives) and misses unrecorded conditions (false negatives). For anemia, under-recording dominated: in 111 patients with preoperative hemoglobin, 68 had laboratory-defined anemia without an |

| Variable | Source table and field | Identification rule | Unknown or missing values | Likely misclassification and its direction |
| --- | --- | --- | --- | --- |
| | | | | anemia diagnosis |
| Heart failure (descriptive only) | As above | As above | As above | Very few cases |
| Gastrointestinal cancer (eligibility) | patient_visit and patient_history | ICD-9 150-157, 159; ICD-10 C15-C26; matching names; secondary, in situ, history-of codes excluded | — | 133 patients (18.2%) qualified only through the undated history table; 12 pancreatic and fewer than 11 other resections had no cancer of the same organ recorded |
| Emergency surgery | PRIMARY_PROCEDURE_NM contains "EMERGENT" | Name only | — | **Identification failed**: no procedure name in the cohort contained "emergent", MOVER has no emergency flag, and ASA has no "E" modifier; emergency surgery is not identifiable. Not used in any model |
| BMI (sensitivity analysis only) | patient_information.HEIGHT (feet and inches text), WEIGHT (ounces) | $kg/m^2$; values <12 or >70 set to missing | 171 of 730 missing (23.4%), mostly missing height; multiply imputed (predictive mean matching, m = 20) | Missingness may depend on unrecorded factors |

| Variable | Source table and field | Identification rule | Unknown or missing values | Likely misclassification and its direction |
| --- | --- | --- | --- | --- |
| Baseline eGFR, preoperative hemoglobin (not in model) | patient_labs (by MRN), most recent value within 30 days before operating-room entry | CKD-EPI 2021 without race | Available for about 17%; not used in the primary model | Available mainly for patients with preoperative inpatient laboratory tests (selected) |
| Intraoperative vasopressor (sensitivity analysis) | patient_medications (by MRN): phenylephrine, norepinephrine, ephedrine, vasopressin, epinephrine; actual administration actions only | Any administration between operating-room entry and exit | No record = not given | Treatment response or mediator rather than confounder |
| Intraoperative blood loss (post hoc only) | Flowsheets: QBL ("OR Intake and Output"), mL, entry to 1 hour after exit | Maximum recorded value (variant: sum) | 151 of 730 without a record (20.7%); coverage varied by procedure (57%-83%) | Most surgeries had a single record; in surgeries with several records only about half increased monotonically, so cumulative versus incremental recording is uncertain |
| Intraoperative transfusion | Flowsheets ("Blood Administration" template) and medication records (blood products) | Any record | Records in fewer than 11 surgeries | **Not reliably identifiable**: no record cannot be taken as no transfusion |
| Preoperative baseline MAP (relative threshold, post hoc) | Flowsheets, RECORD_TYPE = PRE-OP, 24 hours before entry | Median of MAP readings | Missing in 28 surgeries (3.8%); those are excluded from relative-threshold analyses | May include elevated holding-area readings |
| Neuraxial anesthesia (post hoc) | PRIMARY_ANES_TYPE_NM; patient_lda epidural catheters placed from 7 days before entry to exit | Either source | No record = absent | Mainly from primary anesthesia type; may be misclassified |

| Variable | Source table and field | Identification rule | Unknown or missing values | Likely misclassification and its direction |
| --- | --- | --- | --- | --- |
| Intraoperative MAP (exposure) | Flowsheets (MAP, BP, arterial line entries) | See Methods and S8 | Surgeries with <10 readings or <50% coverage excluded | Cuff readings miss brief hypotension (S3.5, Bland-Altman) |

**BMI imputation diagnostics.** Imputation model: outcome, exposure (per 10 minutes), age, sex, ASA (3 categories), procedure type, approach, log case duration, hypertension, diabetes, chronic kidney disease, anemia. Observed BMI percentiles (5th / 25th / 50th / 75th / 95th): 18.6 / 22.4 / 25.9 / 29.6 / 38.0; imputed values pooled over 20 imputations: 18.7 / 22.6 / 25.9 / 29.8 / 38.2 (mean 26.6 vs 26.8; SD 6.2 in both). Means of the imputed values at the last iteration ranged from 25.9 to 27.6 across imputations.

**Discharge disposition (patient_information.DISCH_DISP) and its classification.** Home: Home Routine; Home Healthcare IP Admit Related; Home Healthcare Outside 3 Days. Non-home: Skilled Nursing Facility; Rehab Facility (this hospital); Rehab Facility (not this hospital); Hospice Facility; Hospice Home; Long Term Care Facility; Intermediate/Residential Care w Planned Readmit; Acute Care Facility (not this hospital); Against Medical Advice. In-hospital death: Expired (counted as the primary outcome; excluded from the non-home discharge analysis). Hospice Home was classified as non-home because it indicates end-of-life care; discharge against medical advice was classified as non-home following the prespecified rule (all categories not beginning with "Home"). Each category other than Home Routine, Home Healthcare IP Admit Related, Skilled Nursing Facility, and Rehab Facility (this hospital) had fewer than 11 surgeries.

**Postoperative length of stay.** Hospital discharge time (HOSP_DISCH_TIME) minus operating-room exit (OUT_OR_DTTM). Distribution in the cohort: median 4.1 days (IQR 2.7-7.7; 1st-99th percentile 0.10-29.6; maximum 74.0). Fewer than 11 surgeries had a discharge before operating-room exit (set to missing) and 21 had a postoperative stay below 1 day. The MOVER LOS field agreed with discharge minus admission (correlation 1.000).

#### S8.9 Detailed procedure groups

**Table S8.9a.** Detailed procedure groups used in each cohort's own adjusted models. Values are n (%); denominators are all patients in the cohort. — not applicable in that cohort.

| Procedure group | Confirmation cohort (MOVER) | Discovery cohort (MOVER) | VitalDB |
| --- | --- | --- | --- |
| Procedure group, confirmation cohort | | — | — |
| Colorectal | 413 (24.4) | — | — |
| Upper gastrointestinal | 45 (2.7) | — | — |
| Hepatopancreatobiliary | 119 (7.0) | — | — |
| Cystectomy | 57 (3.4) | — | — |
| Nephrectomy or nephroureterectomy | 341 (20.2) | — | — |
| Prostatectomy | 79 (4.7) | — | — |
| Hysterectomy | 413 (24.4) | — | — |
| Exenteration, cytoreduction or HIPEC | 223 (13.2) | — | — |
| Procedure group, discovery cohort | — | | — |
| Colorectal | — | 429 (58.8) | — |
| Pancreatic | — | 184 (25.2) | — |
| Gastric | — | 53 (7.3) | — |
| Esophageal | — | 50 (6.8) | — |
| Hepatobiliary | — | 14 (1.9) | — |
| Procedure group, VitalDB | — | — | |
| Colorectal | — | — | 668 (49.0) |
| Gastric | — | — | 557 (40.9) |
| Pancreatic | — | — | 138 (10.1) |

#### S8.10 Appendix A of the registered protocol: population C

Appendix A of the registered protocol version 3.0 (population C: procedure-name rules, the eight groups and four broad groups, the matched procedure names, non-elective status and any malignancy) is archived with the registration (https://osf.io/u49w2) and in the public code repository (protocol/appendix/Appendix_A.md).

Full text: Supplementary File 2, A12.16.

##### S8.11 Appendix B of the registered protocol: name rules for O3

*Reproduced from Appendix B of the registered protocol version 3.0 (osf.io/u49w2; repository file public code repository: protocol/appendix/Appendix_B.md, MD5 fcd6d52f0dea6eda8ff38d5a0f84e0d5). Section headings are two levels lower here. Chinese code labels and comments in the code excerpts are given in English, as in S8.1–S8.6, and the code labels in the table are given as the group names of Table 1; the code in the repository uses the original labels. Everything else is verbatim.*

Generated by public code repository: `R/U28_appendix.R` from the code only. The appendix is not built from procedures recorded in population C, which are outcome data.

**Further procedure records.** A further procedure record is another operation (LOG_ID) of the same patient (MRN) whose operating-room entry is after the index operation's operating-room exit and before the index discharge:

public code repository: `R/U24_lib.R`, lines 89–100 (verbatim):

```r
  89 | # ---------- Further operation during the same admission ----------
  90 | # Another LOG_ID of the same MRN whose IN_OR_DTTM is after OUT_OR_DTTM of this operation and before HOSP_DISCH_TIME of this admission (the same rule as "further operation during the same admission" in N1)
  91 | REOP_EXCL <- paste0("\\b(", paste(c("TRACHEOSTOMY", "GASTROSTOMY", "CENTRAL LINE", "PORT", "CATHETER", "BRONCHOSCOPY", "ENDOSCOPY", "EGD", "COLONOSCOPY", "WOUND VAC", "DRESSING"), collapse = "|"), ")\\b")
  92 | reop_pairs <- function(ids) {
  93 |   info <- unique(fread(find_file("patient_information"), select = c("LOG_ID", "MRN", "IN_OR_DTTM", "OUT_OR_DTTM", "HOSP_DISCH_TIME", "PRIMARY_PROCEDURE_NM"),
  94 |                        colClasses = "character", na.strings = NA_STRINGS, showProgress = FALSE), by = "LOG_ID")
  95 |   info[, `:=`(in_or = parse_dt(IN_OR_DTTM, "IN_OR_DTTM"), out_or = parse_dt(OUT_OR_DTTM, "OUT_OR_DTTM"), disch = parse_dt(HOSP_DISCH_TIME, "HOSP_DISCH_TIME"))]
```

```r
  96 |   me <- info[LOG_ID %in% ids, .(LOG_ID, MRN, out_or, disch)]
  97 |   oth <- info[MRN %in% me$MRN, .(MRN, LOG_ID2 = LOG_ID, in_or2 = in_or, name2 = PRIMARY_PROCEDURE_NM)]
  98 |   x <- merge(me, oth, by = "MRN", allow.cartesian = TRUE)[LOG_ID2 != LOG_ID & !is.na(in_or2) & !is.na(out_or) & !is.na(disch) & in_or2 > out_or & in_or2 < disch]
  99 |   x[, minor := grepl(REOP_EXCL, toupper(name2), perl = TRUE)]
 100 |   x[, .(LOG_ID, LOG_ID2, name2, minor)]
```

**U24 minor-procedure rule** (`REOP_EXCL`, line 91): the upper-cased procedure name contains any of the listed terms as a whole word or phrase (`\b(...)\b`), for example TRACHEOSTOMY, PORT or DRESSING anywhere in the name.

**U24b H2c rule** (used for O3):

public code repository: `R/U24b_lib.R`, lines 68–70 (verbatim):

```r
  68 | # ---------- Returns to the operating room (H2c): beyond the U24 sensitivity definition, interventional, catheter-placement and diagnostic procedures are also excluded ----------
  69 | REOP_EXCL2 <- "^(IR|GI)\\b|\\b(INSERTION, DRAIN|THORACENTESIS|PERICARDIOCENTESIS|ECHOCARDIOGRAM|ERCP|SIGMOIDOSCOPY|POUCHOSCOPY|FILTER, INFERIOR VENA CAVA|ASPIRATION BONE MARROW|TUBE CHECK|CYSTOSCOPY)\\b"
  70 | h2c_keep <- function(rp) !rp$minor & !grepl(REOP_EXCL2, toupper(rp$name2), perl = TRUE)
```

- A further procedure counts for O3 only if it is not minor under the U24 rule and does not match `REOP_EXCL2`.
- `^(IR|GI)\b`: the upper-cased name starts with the prefix IR or GI followed by a word boundary (for example a name beginning "IR " or "GI "); IR or GI elsewhere in the name does not match this part.
- The other terms match as whole words or phrases anywhere in the upper-cased name: INSERTION, DRAIN; THORACENTESIS; PERICARDIOCENTESIS; ECHOCARDIOGRAM; ERCP; SIGMOIDOSCOPY; POUCHOSCOPY;

  FILTER, INFERIOR VENA CAVA; ASPIRATION BONE MARROW; TUBE CHECK; CYSTOSCOPY.

- The rules were derived in gastrointestinal surgery (R0) and are applied mechanically to all procedure names in population C.
- O3 is missing (and the patient excluded from O3) when the discharge time is missing or earlier than leaving the operating room (protocol §4).

#### S9. Power simulation for the confirmatory hypotheses

English summary of the internal report of the power simulation (U27 r2, tag `u27-power-r2`, commit ee9c6b1). The r2 plan and code were committed before r2 was run (tag `u27-power-r2-plan`, commit 68284a7). The first run, U27 r1, is retained (tag `u27-power-r1`, commit 174939a; plan and code a2f7b19). A later pre-run commit (264665e) changed only result saving and the run driver. Outcomes were simulated; no real outcome of population C was read.

##### What changed between r1 and r2

- **r2 uses the registered procedure grouping in the core set:** gastrointestinal 577 (colorectal, upper gastrointestinal, hepatopancreatobiliary), urological 477 (cystectomy, nephrectomy or nephroureterectomy, prostatectomy), hysterectomy 413, and exenteration, cytoreduction or HIPEC 223. The counts are asserted in the code.
- **r1 used a different grouping:** the four broad procedure categories of the confirmation-cohort build (variable `big`, revision r3): gastrointestinal 577, urological 477, gynecological 593 and other 43.
- Nothing else changed: scenarios, 1,000 replicates per scenario, seeds, outcome generation, R0 coefficients, the seven procedures and the selection rule.
- The grouping is used only in the core set: CH3a and CH3b when an outcome has 45–199 events, and the exploratory Firth estimate when an outcome is skipped. The full set uses the eight procedure groups. Event counts and all results of CH1

and CH2 were identical between r1 and r2 in all 13,000 replicates; only CH3a and CH3b changed.

#### Data and generation

- Population C exposures and covariates (n = 1,690; tag c0b-exposure-r3).
- Effects for covariates shared with R0 (age, sex, ASA class, approach, log case duration, hypertension, diabetes, chronic kidney disease, anemia) were taken from R0 models refitted post hoc for this purpose. Their exposure ORs reproduced the reported values: O1 primary full model 1.10 (1.04–1.17); O2 non-home discharge, R0 classification, full model 1.12 (1.05–1.20); O3 return to the operating room, Firth 1.14 (1.04–1.23). Any malignancy, non-elective status and procedure group had no effect on O2 and O3.
- O1: one intercept per procedure group (eight groups), solved so that the expected O1 proportion in each group was 25%. O2 and O3: one common intercept, solved so that the expected marginal proportion equaled the target rate. Deaths were not simulated, so all 1,690 patients counted for O2.
- Outcomes were correlated through a shared patient-level latent normal variable (Gaussian copula); the pairwise latent correlation was 0.2 in the primary scenario.
- Seeds: scenario s (1–13), replicate r: `set.seed(27000000 + 10000 × s + r)`. 1,000 replicates per scenario.
- Reproducibility: in r2, the 1,000 replicates of the primary scenario were run a second time with the same seeds and agreed exactly, column by column. (In r1, the whole run was repeated and all 13,000 replicates agreed exactly.)

#### Scenarios

Primary: OR 1.08 per 10 minutes for O1, O2 and O3 (no additional step at 15 minutes); O2 5.3% and O3 3.5%; correlation 0.2. Sensitivity scenarios changed one feature at a time: OR 1.05 or 1.10; O2 and O3 at 0.75, 1 or 1.25 times the R0 rates (non-home 64 of 720–729 survivors, return to the operating room 29/730); correlation 0 or 0.4; a pure step at 15 minutes (OR 1.3 or 1.5) with no continuous effect; and three null or partial-null scenarios.

#### Analysis in each replicate

CH1 (O1, full set, logistic, Wald); CH2 (likelihood-ratio test of linear minutes added to the ≥15-minute indicator and the full set); CH3a (O2, logistic, Wald); CH3b (O3, Firth, profile penalized likelihood). Adjustment sets were chosen from the simulated event counts (≥200 full set; 45–199 core set; <45 skipped, with an exploratory Firth estimate). Logistic models that failed the v1.1 rule or the v2.0 stability check fell back to Firth; Firth failures counted as tested and not confirmed. Seven procedures were compared on the same replicates: the six fixed sequences with CH1 first, and CH1 as gatekeeper followed by Holm.

#### Results (r2) and comparison with r1

Primary scenario (1,000 replicates; Monte Carlo SE ≤ 1.6 percentage points):

| | CH1 | CH2 | CH3a | CH3b |
|---|---|---|---|---|
| Stand-alone power ($P < 0.05$ and OR > 1), r1 | 85.0% | 67.4% | 70.3% | 67.9% |
| Stand-alone power, r2 | 85.0% | 67.4% | 71.4% | 69.5% |
| Confirmation under CH1 gatekeeper + Holm, r1 | 85.0% | 58.5% | 53.9% | 50.2% |
| Confirmation under CH1 gatekeeper + Holm, r2 | 85.0% | 59.0% | 55.2% | 51.8% |

| Quantity | r1 | r2 |
|---|---|---|
| Expected number confirmed, primary scenario, CH1 gatekeeper + Holm | 2.476 | 2.510 |
| Expected number confirmed, primary scenario, six fixed sequences | 2.170–2.272 | 2.211–2.296 |
| Probability of falsely confirming at least one true-null hypothesis, all seven procedures, five null, partial-null and step-only scenarios | 0.016–0.038 | 0.017–0.041 |
| Largest of these probabilities per procedure | 0.029–0.038 | 0.030–0.041 |
| The same probability under CH1 gatekeeper + Holm | 0.020–0.033 | 0.021–0.033 |
| Eligible procedures (threshold 0.05 + 2 Monte Carlo SE = 0.0638 in every one of the five scenarios) | all seven | all seven |
| Selected procedure | CH1 gatekeeper + Holm (no tie) | CH1 gatekeeper + Holm (no tie) |

- Selection rule (fixed before the r1 simulation and unchanged in r2): among eligible procedures, the largest expected number confirmed in the primary scenario; ties within 0.02 resolved in a prespecified order. **Selected in both runs: CH1 as gatekeeper, then Holm.**

- Type I error of CH2 under the pure-step mechanism (identical in r1 and r2): 3.1% (step OR 1.3) and 2.8% (step OR 1.5) for directional confirmation (6.0% two-sided).
- Expected number confirmed under the selected procedure, r2: 0.96 (OR 1.05) to 3.39 (OR 1.10), and 2.41 to 2.76 when only the event rates or the outcome correlation changed (r1: 0.95 to 3.37, and 2.37 to 2.73).
- O2 used the core set in all primary-scenario replicates; O3 used the core set in 97.0% and was skipped in 3.0% (18.5% at 0.75 times the R0 rate). These proportions are identical in r1 and r2, because the event counts are identical.
- No logistic or Firth model failed in any of the 13,000 replicates of r2 (nor of r1).
- Recorded for the earlier rule: stand-alone power of CH2 in the primary scenario was 67.4%, below 80%.

### S10. Confirmatory hypotheses: full results

Results are from the real runs of tag v3-real-r1 (report generated with exact counts; public code repository: `R/U29_report.R`). MOVER counts of 1 to 10 patients or events, and counts from which they could be calculated, are masked here as described at the beginning of this document. Introductory text of the report:

Generated: 2026-10-23 20:35. Registration https://osf.io/u49w2 (2026-10-23 16:28 Taipei time). The analysis code is the frozen version at tag v3-prereal-freeze-r2 (597159d), real mode, two independent runs (byte-identical files: 63 / 63; files passing: 63 / 63; maximum absolute difference: 0); this report is taken from run1. Counts are exact (manuscript convention). [MOVER counts of 1 to 10 of patients or events, and counts from which they could be calculated, are now masked as described at the beginning of this document.] ORs are per 10 minutes (for CH2, the linear minutes term), with two decimals; P values have three decimals (scientific notation when $< 0.001$).

#### S10.1 Event count (protocol §4; tag c1-eventcount-r1)

| Outcome | n | events | Adjustment set chosen by event count |
| --- | --- | --- | --- |
| O1 | 1,690 | 423 | full |
| O2 | 1,680–1,689 | 73 | core |

| Outcome | n | events | Adjustment set chosen by event count |
| --- | --- | --- | --- |
| O3 | 1,690 | 30 | skip |
| O4 | 1,690 | 97 | core |

Reasons for exclusion (patients):

| n | O1_unc_dead | O1_unc_excl | O2_dead | O2_dispo_missing | O3_missing | O4_missing |
| --- | --- | --- | --- | --- | --- | --- |
| 1,690 | 0 | 0 | <11 | 0 | 0 | 0 |

| Hypothesis | Adjustment set |
| --- | --- |
| CH1 | full |
| CH2 | full |
| CH3a | core |
| CH3b | skip |
| O4 | core |

#### S10.2 Module C1: the four confirmatory hypotheses (CH1 gatekeeper, then Holm) and O4

Holm thresholds: after CH1 is confirmed, hypotheses among CH2, CH3a and CH3b that were not skipped are tested sequentially in increasing order of P, requiring $P < 0.05 / (k - j + 1)$. A P from a failed fit counts as 1. If CH1 is not confirmed, the others are recorded as not tested.

| Hypothesis | Status | Adjustment set | Would be skipped by event count | Method | Firth fallback | df | n | events |
|---|---|---|---|---|---|---|---|---|
| CH1 | Confirmed | full | No | logistic | No | 20 | 1,690 | 423 |
| CH2 | Confirmed | full | No | logistic | No | 21 | 1,690 | 423 |
| CH3a | Confirmed | core | No | logistic | No | 9 | 1,680–1,689 | 73 |
| CH3b | Skipped | core | Yes | Firth | No | 9 | 1,690 | 30 |
| O4 | Secondary analysis 1 | core | No | logistic | No | 9 | 1,690 | 97 |

| Hypothesis | OR (95% CI) | P | Holm threshold | Compatibility ratio (95% CI) | Compatibility |
| --- | --- | --- | --- | --- | --- |
| CH1 | 1.12 (1.06–1.19) | 4.70e-05 | 0.05 (gatekeeper) | 1.02 (0.94–1.10) | Compatible |
| CH2 | 1.07 (1.00–1.14) | 0.036 | 0.05 / 1 = 0.0500 (2nd smallest P) | 0.96 (0.87–1.05) | Compatible |
| CH3a | 1.09 (1.03–1.17) | 0.006 | 0.05 / 2 = 0.0250 (1st smallest P) | 1.01 (0.92–1.10) | Compatible |
| CH3b | 1.03 (0.92–1.11) | 0.558 | — | 0.92 (0.82–1.03) | Compatible |
| O4 | 1.06 (1.00–1.12) | 0.065 | — | 0.97 (0.90–1.06) | Compatible |

**Figure S10.2a.** Associations in the confirmation cohort, with discovery-cohort references. Odds ratios per 10 minutes with MAP below 65 mmHg and 95% CIs for CH1 (prolonged stay or in-hospital death), CH2 (minutes given a ≥15-minute indicator), CH3a (non-home discharge), CH3b (return to the operating room; skipped, exploratory Firth estimate), the composite (secondary) and CH1 with specification minutes (secondary), with the number of events for each model. Gray: the discovery-cohort reference estimate selected in the confirmation protocol, for the same adjustment set; references for CH2, CH3a, CH3b and the composite were selected post hoc and may be inflated. Status: confirmed, skipped or secondary. Ratios of confirmation to discovery ORs are in Supplement S10.5.

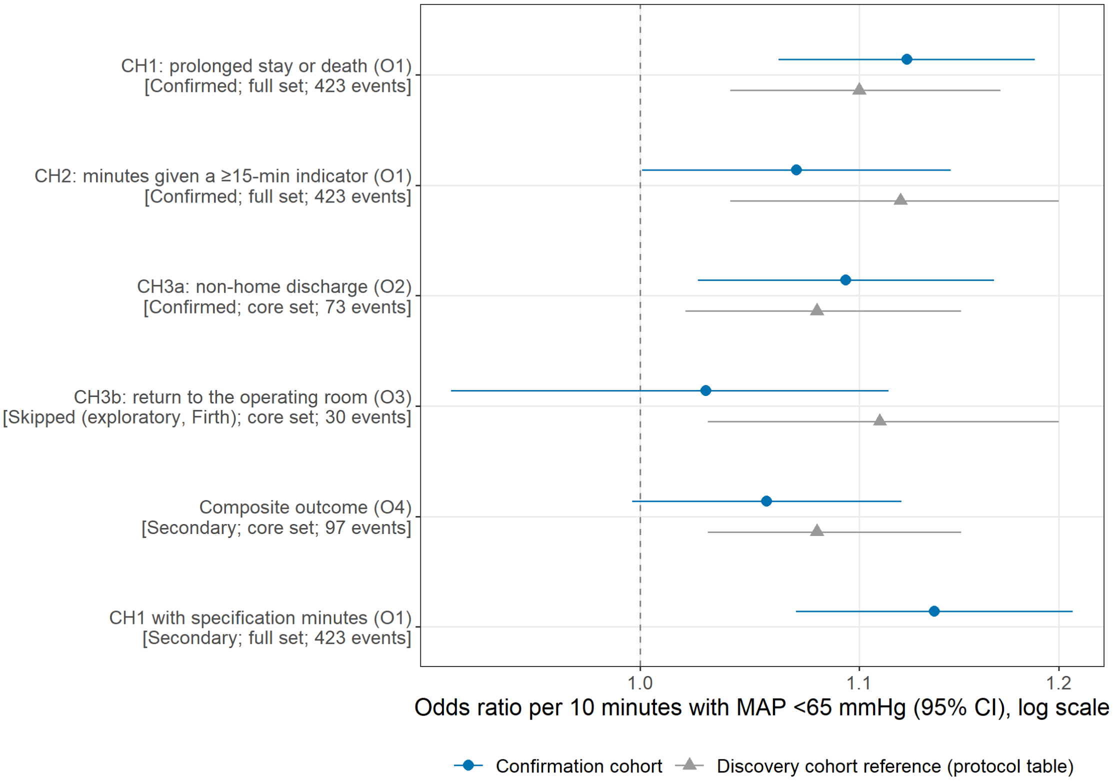


When CH3b is skipped (reported as not tested in the main text), the exploratory estimate from Firth regression with the core set is reported; O4 is secondary analysis 1.

#### S10.3 Module C1: secondary analyses 1–7 and the AIC comparison

**AIC comparison (O1)**: AIC(indicator) − AIC(linear); ≥ 2 is read as distinguishable; 2,000 bootstrap resamples.

| comparison | indicator | delta_aic | distinguishable | boot_p025 | boot_median | boot_p975 | boot_prop_ge2 | boot_failed |
| --- | --- | --- | --- | --- | --- | --- | --- | --- |
| ge15 | i15 | 0.098 | No | -16.761 | 0.368 | 17.696 | 0.424 | 0 |
| gt15 | i15gt | 2.723 | Yes | -12.625 | 2.824 | 20.534 | 0.543 | 0 |

**Secondary analysis 1 (O4)**: see the O4 row in section 2.

**Secondary analysis 2 (spline; knots at 1, 15 and 73.9 minutes)**:

| outcome | set | fit_ok | p_overall | or15 | or30 | or60 |
| --- | --- | --- | --- | --- | --- | --- |
| O1 | full | Yes | 5.50e-06 | 1.507 | 2.016 | 2.656 |
| O2 | core | Yes | 0.006 | 1.674 | 2.399 | 3.318 |
| O4 | core | Yes | 0.033 | 1.503 | 1.975 | 2.420 |

*or15, or30 and or60 are odds ratios at 15, 30 and 60 minutes versus 0 minutes. The frozen output gives no confidence intervals or test of nonlinearity; both were added after the confirmatory analysis (post hoc; Supplement S2.10) and are shown in the next table. For comparison, the linear estimate of CH1 (OR 1.12 per 10 minutes) corresponds to 1.19, 1.40 and 1.97 at the same points, so the spline point estimates rose more steeply at low minutes.*

**Secondary analysis 2: confidence intervals and test of nonlinearity (post hoc; tag f19-real-r1)**:

| outcome | set | n | events | or15 (95% CI) | or30 (95% CI) | or60 (95% CI) | nonlinearity: Wald chi-square (1 df) | nonlinearity: P |
| --- | --- | --- | --- | --- | --- | --- | --- | --- |
| O1 | full | 1,690 | 423 | 1.507 (1.223–1.858) | 2.016 (1.447–2.808) | 2.656 (1.790–3.943) | 6.157 | 0.013 |
| O2 | core | 1,680–1,689 | 73 | 1.674 (1.117–2.509) | 2.399 (1.246–4.621) | 3.318 (1.505–7.315) | 3.610 | 0.057 |
| O4 | core | 1,690 | 97 | 1.503 (1.064–2.124) | 1.975 (1.130–3.453) | 2.420 (1.235–4.742) | 3.623 | 0.057 |

*Post hoc, after a review of the manuscript before submission (Supplement S2.10). The registered spline models were refitted with the frozen code, and intervals were written only after every frozen estimate (fit status, overall P, or15, or30 and or60, and the linear OR with its CI) had been reproduced exactly. Intervals are Wald intervals for the contrast with 0 minutes (log OR ± 1.96 × SE, from the model's variance–covariance matrix). The test of nonlinearity is a 1-df Wald test of the nonlinear spline term, the same type of test as the frozen overall test (2 df). The P values are descriptive and are not used to judge whether the association is linear; none of these results is reported in the main text.*

**Secondary analysis 3 (≥30-minute indicator vs linear minutes, ΔAIC)**:

| outcome | set | delta_aic |
| --- | --- | --- |
| O2 | core | -2.823 |
| O4 | core | -1.352 |

#### **Secondary analysis 4 (subgroups, O1)**:

| subgroup | n | events | df | method | fit_ok | or | lo | hi |
|---|---|---|---|---|---|---|---|---|
| Gastrointestinal surgery | 577 | 144 | 15 | logistic | Yes | 1.129 | 1.033 | 1.234 |
| Malignant indication | 830 | 238 | 19 | logistic | Yes | 1.125 | 1.043 | 1.213 |
| Arterial-line cases | 534 | 208 | 20 | logistic | Yes | 1.094 | 1.020 | 1.173 |

#### **Secondary analysis 5 (specification minutes in place of engine minutes)**:

| hyp | set | n | or | lo | hi | method |
|---|---|---|---|---|---|---|
| CH1 | full | 1,690 | 1.137 | 1.070 | 1.207 | logistic |
| CH3a | core | 1,680–1,689 | 1.107 | 1.033 | 1.186 | logistic |
| CH3b | skip | — | — | — | — | — |
| O4 | core | 1,690 | 1.065 | 1.000 | 1.133 | logistic |

#### **Secondary analysis 6 (E-values)**:

| hyp | outcome | observed_prop | sqrt_transform | rule | e_point | e_ci |
|---|---|---|---|---|---|---|
| CH1 | O1 | 0.250 | Yes | Observed event proportion ≥15%: OR first converted to an approximate RR by the square root | 1.311 | 1.208 |
| CH3a | O2 | 0.043 | No | Observed event proportion <15%: OR used directly (rare outcome) | 1.414 | 1.187 |
| CH3b | O3 | 0.018 | No | Observed event proportion <15%: OR used directly (rare outcome) | 1.202 | 1 |
| O4 | O4 | 0.057 | No | Observed event proportion <15%: OR used directly (rare outcome) | 1.301 | 1 |

#### **Secondary analysis 7 (excluding the 33 patients of the time-of-day screening; Section S6.3)**:

| hyp | set | main_skipped | n | events | method | fit_ok | or | lo | hi | p |
|---|---|---|---|---|---|---|---|---|---|---|
| CH1 | full | No | 1,657 | masked | logistic | Yes | 1.117 | 1.056 | 1.182 | 1.25e-04 |
| CH2 | full | No | 1,657 | masked | logistic | Yes | 1.060 | 0.992 | 1.133 | 0.071 |
| CH3a | core | No | 1,647–1,656 | 73 | logistic | Yes | 1.093 | 1.025 | 1.166 | 0.007 |
| CH3b | core | Yes | 1,657 | 30 | Firth | Yes | 1.029 | 0.921 | 1.114 | 0.561 |

#### S10.4 Outcomes by sex (post hoc, descriptive)

**Outcomes by sex in the confirmation cohort (post hoc, descriptive; following the journal's sex and gender reporting guidance).**

| Outcome | Female, events / n (%) | Male, events / n (%) | All, events / n (%) |
| --- | --- | --- | --- |
| O1: prolonged stay or in-hospital death | 254 / 1,070 (23.7) | 169 / 620 (27.3) | 423 / 1,690 (25.0) |
| O2: non-home discharge among survivors | 48 / 1,060–1,070 (4.5) | 25 / 610–619 (masked) | 73 / 1,680–1,689 (4.3) |
| O3: return to the operating room | 15 / 1,070 (1.4) | 15 / 620 (2.4) | 30 / 1,690 (1.8) |
| O4: composite of death, O2 or O3 | 61 / 1,070 (5.7) | 36 / 620 (5.8) | 97 / 1,690 (5.7) |

*Counts and percentages only: no exposure was used and no model was fitted. Sex as recorded in the MOVER patient information (SEX field): 1,070 female and 620 male patients. Outcomes as defined in the registered protocol (Module C1); denominators exclude patients for whom an outcome was undefined (O2: in-hospital deaths and missing disposition).*

#### S10.5 Ratios of confirmation to discovery odds ratios

**Figure S10.5a.** Ratios of the confirmation-cohort to the discovery-cohort odds ratios per 10 minutes with MAP below 65 mmHg (95% CI) for CH1, CH2, CH3a, CH3b and the composite outcome O4, with the adjustment set used in the confirmation cohort. A CI including 1 was read as compatible, not equivalent; the discovery references for CH2, O2 and O3 had been selected post hoc. Values: Supplement S10.2.

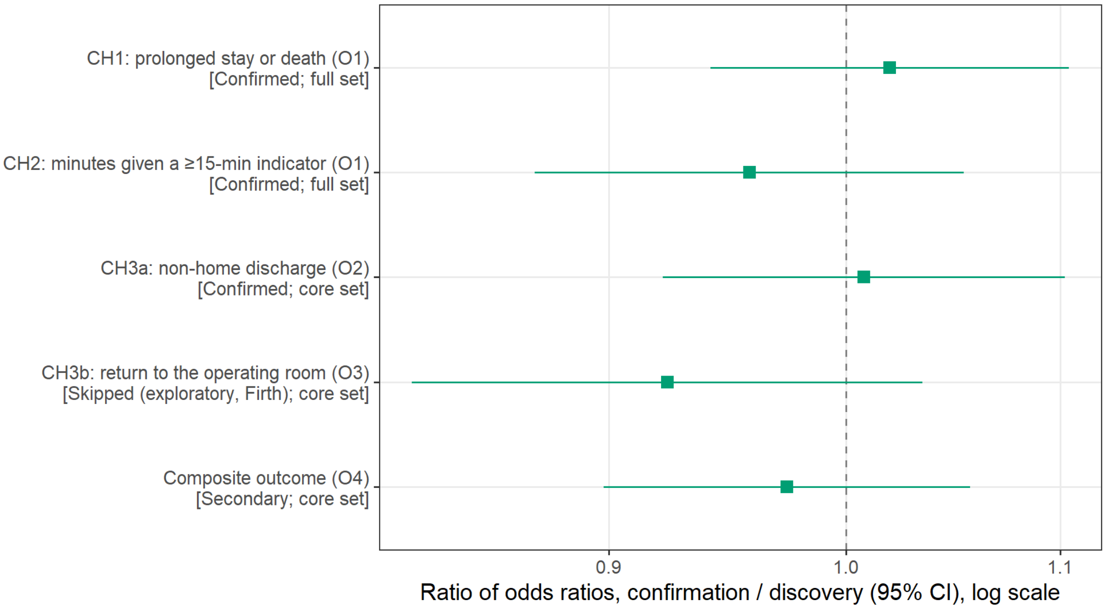


#### S10.6 Unadjusted estimates (post hoc, descriptive)

Added post hoc for STROBE item 16(a) (plan, public code repository: protocol/U32_plan.md, tag u32-plan-r1). For each confirmatory hypothesis and O4, models were refitted in the confirmation cohort with the same outcome, patients and exposure (OR per 10 minutes below 65 mmHg, engine) without covariates. CH2 included only the ≥15-minute indicator and minutes, with the likelihood-ratio test; CH3b used Firth regression as in the registered analysis. The adjusted estimates of the registered analysis (S10.2) are shown alongside. No Holm correction is applied and the unadjusted estimates are not interpreted as confirmatory.

| Hypothesis | Outcome | Unadjusted model | n | Events | Unadjusted OR per 10 min (95% CI) | P | Method | Registered adjusted OR (95% CI) | P | Adjustment set |
|---|---|---|---|---|---|---|---|---|---|---|
| CH1 | O1 | exposure only | 1,690 | 423 | 1.23 (1.17–1.29) | 9.51e-18 | logistic | 1.12 (1.06–1.19) | 4.70e-05 | full |
| CH2 | O1 | ≥15-minute indicator + minutes; likelihood-ratio test | 1,690 | 423 | 1.16 (1.09–1.23) | 9.47e-08 | logistic | 1.07 (1.00–1.14) | 0.036 | full |
| CH3a | O2 | exposure only | 1,680–1,689 | 73 | 1.15 (1.09–1.21) | 1.61e-07 | logistic | 1.09 (1.03–1.17) | 0.006 | core |
| CH3b | O3 | exposure only (Firth, as in the registered analysis) | 1,690 | 30 | 1.09 (1.00–1.16) | 0.060 | Firth | 1.03 (0.92–1.11) | 0.558 | core |
| O4 | O4 | exposure only | 1,690 | 97 | 1.13 (1.08–1.18) | 8.79e-07 | logistic | 1.06 (1.00–1.12) | 0.065 | core |

*CH2: the OR is for the minutes term; P is from the likelihood-ratio test of the minutes term given the indicator (the same construction as the registered CH2). The registered CH3b analysis was skipped because of its event count; the exploratory estimate used Firth regression with the core set.*

### S11. Published-specification recomputation: full results

#### S11.1 Module M results (v3-real-r1)

*Note.* Five-minute-median values in this section were updated after the correction described in Supplement S2 (tag u42-d3fix-r1).

*Module M (protocol §5; exposure data only)*

Columns of the reclassification tables: n; numbers flagged under the reference and comparison rules; flagged → not flagged and not flagged → flagged; proportion reclassified; net difference (flagged proportion, comparison − reference) with bootstrap 95% CI; kappa (post hoc 95% CIs for the kappa values of main-text Table 2: Table S11.1a); size of the 10–20-minute subset and its reclassification in both directions. Each comparison was resampled separately, so the same contrast in Items 2 and 3 can have slightly different limits.

Discovery cohort R0 (MOVER gastrointestinal cancer, n = 730)

| Cases | Specification window undefined | Arterial line | Cases with records not on whole minutes |
| --- | --- | --- | --- |
| 730 | 0 | 320 | 51 |

### Item 1: specification combination vs engine combination

| Comparison | Subset | n | ref_flag | comp_flag | flag_to_not | not_to_flag | reclass_prop | net_diff | net_lo | net_hi | kappa | near_n | near_flag_to_not | near_not_to_flag |
|---|---|---|---|---|---|---|---|---|---|---|---|---|---|---|
| Engine >15 vs specification >15 | All | 730 | 271 | 265 | 12 | 6 | 0.025 | -0.008 | -0.019 | 0.003 | 0.947 | 128 | 7 | 5 |
| Engine ≥15 vs specification ≥15 (sensitivity) | All | 730 | 284 | 277 | 12 | 5 | 0.023 | -0.010 | -0.021 | 0.001 | 0.951 | 128 | 9 | 4 |
| Engine >15 vs specification >15 (each source carried forward first, then the higher value) | All | 730 | 271 | 250 | 27 | 6 | 0.045 | -0.029 | -0.044 | -0.014 | 0.902 | 128 | 13 | 5 |
| Engine >15 vs specification >15 (excluding cases whose first valid MAP in the specification window is <65) | All | 705 | 248 | 244 | 9 | 5 | 0.020 | -0.006 | -0.017 | 0.004 | 0.956 | 127 | 6 | 5 |
| Engine >15 vs specification >15 | Arterial line | 320 | 182 | 181 | 7 | 6 | 0.041 | -0.003 | -0.025 | 0.019 | 0.917 | 46 | 3 | 5 |
| Engine ≥15 vs specification ≥15 (sensitivity) | Arterial line | 320 | 187 | 182 | 10 | 5 | 0.047 | -0.016 | -0.041 | 0.006 | 0.904 | 46 | 7 | 4 |
| Engine >15 vs specification >15 (each source carried forward first, then the higher value) | Arterial line | 320 | 182 | 166 | 22 | 6 | 0.087 | -0.050 | -0.084 | -0.019 | 0.824 | 46 | 9 | 5 |
| Engine >15 vs specification >15 (excluding cases whose first valid MAP in the specification window is <65) | Arterial line | 296 | 159 | 160 | 4 | 5 | 0.030 | 0.003 | -0.017 | 0.024 | 0.939 | 45 | 2 | 5 |
| Engine >15 vs specification >15 | Other | 410 | 89 | 84 | 5 | 0 | 0.012 | -0.012 | -0.024 | -0.002 | 0.963 | 82 | 4 | 0 |
| Engine ≥15 vs specification ≥15 (sensitivity) | Other | 410 | 97 | 95 | 2 | 0 | 0.005 | -0.005 | -0.012 | 0.000 | 0.986 | 82 | 2 | 0 |
| Engine >15 vs specification >15 (each source carried forward first, then the higher value) | Other | 410 | 89 | 84 | 5 | 0 | 0.012 | -0.012 | -0.024 | -0.002 | 0.963 | 82 | 4 | 0 |
| Engine >15 vs specification >15 (excluding cases whose first valid MAP in the specification window is <65) | Other | 409 | 89 | 84 | 5 | 0 | 0.012 | -0.012 | -0.024 | -0.002 | 0.963 | 82 | 4 | 0 |

| n | Specification minus engine minutes, median | P25 | P75 | Mean |
| --- | --- | --- | --- | --- |
| 730 | 0 | -1 | 0 | -1.233 |

### Item 2: five-minute medians (D3, arterial-line cases)

| Comparison | Subset | n | ref_flag | comp_flag | flag_to_not | not_to_flag | reclass_prop | net_diff | net_lo | net_hi | kappa | near_n | near_flag_to_not | near_not_to_flag |
|---|---|---|---|---|---|---|---|---|---|---|---|---|---|---|
| Specification at full resolution vs five-minute medians (start at minute 0) | Arterial line | 320 | 181 | 148 | 33 | 0 | 0.103 | -0.103 | -0.138 | -0.069 | 0.796 | 46 | 11 | 0 |
| Specification at full resolution vs five-minute medians (start at minute 1) | Arterial line | 320 | 181 | 147 | 34 | 0 | 0.106 | -0.106 | -0.141 | -0.075 | 0.790 | 46 | 12 | 0 |
| Specification at full resolution vs five-minute medians (start at minute 2) | Arterial line | 320 | 181 | 148 | 33 | 0 | 0.103 | -0.103 | -0.138 | -0.072 | 0.796 | 46 | 12 | 0 |
| Specification at full resolution vs five-minute medians (start at minute 3) | Arterial line | 320 | 181 | 147 | 34 | 0 | 0.106 | -0.106 | -0.141 | -0.072 | 0.790 | 46 | 12 | 0 |
| Specification at full resolution vs five-minute medians (start at minute 4) | Arterial line | 320 | 181 | 147 | 34 | 0 | 0.106 | -0.106 | -0.141 | -0.072 | 0.790 | 46 | 13 | 0 |

### Item 3: each of the eight combinations against the specification combination

| Comparison | Subset | n | ref_flag | comp_flag | flag_to_not | not_to_flag | reclass_prop | net_diff | net_lo | net_hi | kappa | near_n | near_flag_to_not | near_not_to_flag |
|---|---|---|---|---|---|---|---|---|---|---|---|---|---|---|
| f_eng_5_0 vs specification combination | Arterial line | 320 | 181 | 138 | 43 | 0 | 0.134 | -0.134 | -0.172 | -0.097 | 0.736 | 46 | 16 | 0 |
| f_eng_5_full vs specification combination | Arterial line | 320 | 181 | 181 | 6 | 6 | 0.037 | 0.000 | -0.022 | 0.022 | 0.924 | 46 | 5 | 3 |
| f_eng_15_0 vs specification combination | Arterial line | 320 | 181 | 138 | 43 | 0 | 0.134 | -0.134 | -0.172 | -0.100 | 0.736 | 46 | 16 | 0 |
| f_eng_15_full vs specification combination | Arterial line | 320 | 181 | 182 | 6 | 7 | 0.041 | 0.003 | -0.019 | 0.025 | 0.917 | 46 | 5 | 3 |
| f_spec_5_0 vs specification combination | Arterial line | 320 | 181 | 148 | 33 | 0 | 0.103 | -0.103 | -0.138 | -0.072 | 0.796 | 46 | 11 | 0 |
| f_spec_5_full vs specification combination | Arterial line | 320 | 181 | 181 | 0 | 0 | 0.000 | 0.000 | 0.000 | 0.000 | 1 | 46 | 0 | 0 |
| f_spec_15_0 vs specification combination | Arterial line | 320 | 181 | 149 | 32 | 0 | 0.100 | -0.100 | -0.134 | -0.069 | 0.802 | 46 | 11 | 0 |
| f_spec_15_full vs specification combination | Arterial line | 320 | 181 | 183 | 0 | 2 | 0.006 | 0.006 | 0.000 | 0.016 | 0.987 | 46 | 0 | 0 |

### Item 3: the 12 paths that change one rule at a time

| Comparison | Subset | n | ref_flag | comp_flag | flag_to_not | not_to_flag | reclass_prop | net_diff | net_lo | net_hi | kappa | near_n | near_flag_to_not | near_not_to_flag |
|---|---|---|---|---|---|---|---|---|---|---|---|---|---|---|
| f_eng_5_0 → f_eng_5_full | Arterial line | 320 | 138 | 181 | 0 | 43 | 0.134 | 0.134 | 0.097 | 0.169 | 0.736 | 46 | 0 | 14 |
| f_eng_5_0 → f_eng_15_0 | Arterial line | 320 | 138 | 138 | 0 | 0 | 0.000 | 0.000 | 0.000 | 0.000 | 1 | 46 | 0 | 0 |
| f_eng_5_0 → | Arterial line | 320 | 138 | 148 | 2 | 12 | 0.044 | 0.031 | 0.009 | 0.053 | 0.912 | 46 | 0 | 5 |

| Comparison | Subset | n | ref_flag | comp_flag | flag_to_not | not_to_flag | reclass_prop | net_diff | net_lo | net_hi | kappa | near_n | near_flag_to_not | near_not_to_flag |
|---|---|---|---|---|---|---|---|---|---|---|---|---|---|---|
| f_spec_5_0 | | | | | | | | | | | | | | |
| f_eng_5_full → f_eng_15_full | Arterial line | 320 | 181 | 182 | 0 | 1 | 0.003 | 0.003 | 0.000 | 0.009 | 0.994 | 46 | 0 | 0 |
| f_eng_5_full → f_spec_5_full | Arterial line | 320 | 181 | 181 | 6 | 6 | 0.037 | 0.000 | -0.019 | 0.022 | 0.924 | 46 | 3 | 5 |
| f_eng_15_0 → f_eng_15_full | Arterial line | 320 | 138 | 182 | 0 | 44 | 0.138 | 0.138 | 0.100 | 0.178 | 0.730 | 46 | 0 | 14 |
| f_eng_15_0 → f_spec_15_0 | Arterial line | 320 | 138 | 149 | 2 | 13 | 0.047 | 0.034 | 0.012 | 0.059 | 0.905 | 46 | 0 | 5 |
| f_eng_15_full → f_spec_15_full | Arterial line | 320 | 182 | 183 | 6 | 7 | 0.041 | 0.003 | -0.019 | 0.025 | 0.917 | 46 | 3 | 5 |
| f_spec_5_0 → f_spec_5_full | Arterial line | 320 | 148 | 181 | 0 | 33 | 0.103 | 0.103 | 0.072 | 0.138 | 0.796 | 46 | 0 | 11 |
| f_spec_5_0 → f_spec_15_0 | Arterial line | 320 | 148 | 149 | 0 | 1 | 0.003 | 0.003 | 0.000 | 0.009 | 0.994 | 46 | 0 | 0 |
| f_spec_5_full → f_spec_15_full | Arterial line | 320 | 181 | 183 | 0 | 2 | 0.006 | 0.006 | 0.000 | 0.016 | 0.987 | 46 | 0 | 0 |
| f_spec_15_0 → f_spec_15_full | Arterial line | 320 | 149 | 183 | 0 | 34 | 0.106 | 0.106 | 0.072 | 0.141 | 0.790 | 46 | 0 | 11 |

#### Item 4: bounds from H and U (flagged regardless, not flagged regardless, indeterminate)

| Rule | Subset | Boundary | n | Flagged regardless | Not flagged regardless | Indeterminate | Proportion indeterminate | Flagged proportion, lower bound | Flagged proportion, upper bound |
|---|---|---|---|---|---|---|---|---|---|
| Engine combination | All | >15 | 730 | 271 | 246 | 213 | 0.292 | 0.371 | 0.663 |
| Engine combination | All | ≥15 | 730 | 284 | 236 | 210 | 0.288 | 0.389 | 0.677 |
| Specification combination | All | >15 | 730 | 265 | 331 | 134 | 0.184 | 0.363 | 0.547 |
| Specification combination | All | ≥15 | 730 | 277 | 313 | 140 | 0.192 | 0.379 | 0.571 |
| Engine combination | Arterial line | >15 | 320 | 182 | 2 | 136 | 0.425 | 0.569 | 0.994 |
| Engine combination | Arterial line | ≥15 | 320 | 187 | 2 | 131 | 0.409 | 0.584 | 0.994 |
| Specification combination | Arterial line | >15 | 320 | 181 | 113 | 26 | 0.081 | 0.566 | 0.647 |
| Specification combination | Arterial line | ≥15 | 320 | 182 | 106 | 32 | 0.100 | 0.569 | 0.669 |
| Engine combination | Other | >15 | 410 | 89 | 244 | 77 | 0.188 | 0.217 | 0.405 |
| Engine combination | Other | ≥15 | 410 | 97 | 234 | 79 | 0.193 | 0.237 | 0.429 |
| Specification combination | Other | >15 | 410 | 84 | 218 | 108 | 0.263 | 0.205 | 0.468 |
| Specification combination | Other | ≥15 | 410 | 95 | 207 | 108 | 0.263 | 0.232 | 0.495 |
| Specification combination, five-minute medians (start 0) | Arterial line | >15 | 320 | 148 | 120 | 52 | 0.163 | 0.463 | 0.625 |
| Specification combination, five-minute medians (start 0) | Arterial line | ≥15 | 320 | 153 | 110 | 57 | 0.178 | 0.478 | 0.656 |
| Specification combination, five-minute medians (start 1) | Arterial line | >15 | 320 | 147 | 114 | 59 | 0.184 | 0.459 | 0.644 |
| Specification combination, five-minute medians (start 1) | Arterial line | ≥15 | 320 | 155 | 107 | 58 | 0.181 | 0.484 | 0.666 |
| Specification combination, five-minute medians (start 2) | Arterial line | >15 | 320 | 148 | 114 | 58 | 0.181 | 0.463 | 0.644 |
| Specification combination, five-minute medians (start 2) | Arterial line | ≥15 | 320 | 154 | 110 | 56 | 0.175 | 0.481 | 0.656 |

| Rule | Subset | Boundary | n | Flagged regardless | Not flagged regardless | Indeterminate | Proportion indeterminate | Flagged proportion, lower bound | Flagged proportion, upper bound |
|---|---|---|---|---|---|---|---|---|---|
| Specification combination, five-minute medians (start 3) | Arterial line | >15 | 320 | 147 | 122 | 51 | 0.159 | 0.459 | 0.619 |
| Specification combination, five-minute medians (start 3) | Arterial line | ≥15 | 320 | 152 | 114 | 54 | 0.169 | 0.475 | 0.644 |
| Specification combination, five-minute medians (start 4) | Arterial line | >15 | 320 | 147 | 118 | 55 | 0.172 | 0.459 | 0.631 |
| Specification combination, five-minute medians (start 4) | Arterial line | ≥15 | 320 | 154 | 112 | 54 | 0.169 | 0.481 | 0.650 |
| f_eng_5_0 | Arterial line | >15 | 320 | 138 | 11 | 171 | 0.534 | 0.431 | 0.966 |
| f_eng_5_0 | Arterial line | ≥15 | 320 | 151 | 6 | 163 | 0.509 | 0.472 | 0.981 |
| f_eng_5_full | Arterial line | >15 | 320 | 181 | 11 | 128 | 0.400 | 0.566 | 0.966 |
| f_eng_5_full | Arterial line | ≥15 | 320 | 186 | 9 | 125 | 0.391 | 0.581 | 0.972 |
| f_eng_15_0 | Arterial line | >15 | 320 | 138 | 11 | 171 | 0.534 | 0.431 | 0.966 |
| f_eng_15_0 | Arterial line | ≥15 | 320 | 151 | 6 | 163 | 0.509 | 0.472 | 0.981 |
| f_eng_15_full | Arterial line | >15 | 320 | 182 | 16 | 122 | 0.381 | 0.569 | 0.950 |
| f_eng_15_full | Arterial line | ≥15 | 320 | 187 | 11 | 122 | 0.381 | 0.584 | 0.966 |
| f_spec_5_0 | Arterial line | >15 | 320 | 148 | 120 | 52 | 0.163 | 0.463 | 0.625 |
| f_spec_5_0 | Arterial line | ≥15 | 320 | 153 | 110 | 57 | 0.178 | 0.478 | 0.656 |
| f_spec_5_full | Arterial line | >15 | 320 | 181 | 113 | 26 | 0.081 | 0.566 | 0.647 |
| f_spec_5_full | Arterial line | ≥15 | 320 | 182 | 106 | 32 | 0.100 | 0.569 | 0.669 |
| f_spec_15_0 | Arterial line | >15 | 320 | 149 | 128 | 43 | 0.134 | 0.466 | 0.600 |
| f_spec_15_0 | Arterial line | ≥15 | 320 | 155 | 121 | 44 | 0.138 | 0.484 | 0.622 |
| f_spec_15_full | Arterial line | >15 | 320 | 183 | 137 | 0 | 0.000 | 0.572 | 0.572 |
| f_spec_15_full | Arterial line | ≥15 | 320 | 183 | 136 | 1 | 0.003 | 0.572 | 0.575 |

#### Item 5: by monitoring modality

| Monitoring | n | Flagged under specification, >15 | Proportion, >15 | Flagged under specification, ≥15 | Proportion, ≥15 |
| --- | --- | --- | --- | --- | --- |
| Other | 410 | 84 | 0.205 | 95 | 0.232 |
| Arterial line | 320 | 181 | 0.566 | 182 | 0.569 |

Confirmation cohort, population C (MOVER, n = 1,690)

| Cases | Specification window undefined | Arterial line | Cases with records not on whole minutes |
| --- | --- | --- | --- |
| 1,690 | 0 | 534 | 104 |

### Item 1: specification combination vs engine combination

| Comparison | Subset | n | ref_flag | comp_flag | flag_to_not | not_to_flag | reclass_prop | net_diff | net_lo | net_hi | kappa | near_n | near_flag_to_not | near_not_to_flag |
|---|---|---|---|---|---|---|---|---|---|---|---|---|---|---|
| Engine >15 vs specification >15 | All | 1,690 | 516 | 488 | 37 | 9 | 0.027 | -0.017 | -0.024 | -0.009 | 0.935 | 304 | 24 | 7 |
| Engine ≥15 vs specification ≥15 (sensitivity) | All | 1,690 | 550 | 525 | 34 | 9 | 0.025 | -0.015 | -0.022 | -0.008 | 0.941 | 304 | 25 | 7 |
| Engine >15 vs specification >15 (each source carried forward first, then the higher value) | All | 1,690 | 516 | 443 | 78 | 5 | 0.049 | -0.043 | -0.054 | -0.033 | 0.879 | 304 | 35 | 3 |
| Engine >15 vs specification >15 (excluding cases whose first valid MAP in the specification window is <65) | All | 1,646 | 476 | 454 | 31 | 9 | 0.024 | -0.013 | -0.021 | -0.006 | 0.940 | 297 | 20 | 7 |
| Engine >15 vs specification >15 | Arterial line | 534 | 254 | 248 | 15 | 9 | 0.045 | -0.011 | -0.030 | 0.006 | 0.910 | 93 | 9 | 7 |
| Engine ≥15 vs specification ≥15 (sensitivity) | Arterial line | 534 | 262 | 256 | 15 | 9 | 0.045 | -0.011 | -0.030 | 0.006 | 0.910 | 93 | 11 | 7 |
| Engine >15 vs specification >15 (each source carried forward first, then the higher value) | Arterial line | 534 | 254 | 203 | 56 | 5 | 0.114 | -0.096 | -0.124 | -0.069 | 0.769 | 93 | 20 | 3 |
| Engine >15 vs specification >15 (excluding cases whose first valid MAP in the specification window is <65) | Arterial line | 495 | 219 | 217 | 11 | 9 | 0.040 | -0.004 | -0.022 | 0.014 | 0.918 | 88 | 7 | 7 |
| Engine >15 vs specification >15 | Other | 1,156 | 262 | 240 | 22 | 0 | 0.019 | -0.019 | -0.027 | -0.011 | 0.944 | 211 | 15 | 0 |
| Engine ≥15 vs specification ≥15 (sensitivity) | Other | 1,156 | 288 | 269 | 19 | 0 | 0.016 | -0.016 | -0.024 | -0.010 | 0.955 | 211 | 14 | 0 |
| Engine >15 vs specification >15 (each source carried forward first, then the higher value) | Other | 1,156 | 262 | 240 | 22 | 0 | 0.019 | -0.019 | -0.027 | -0.011 | 0.944 | 211 | 15 | 0 |
| Engine >15 vs specification >15 (excluding cases whose first valid MAP in the specification window is <65) | Other | 1,151 | 257 | 237 | 20 | 0 | 0.017 | -0.017 | -0.025 | -0.010 | 0.948 | 209 | 13 | 0 |

| n | Specification minus engine minutes, median | P25 | P75 | Mean |
| --- | --- | --- | --- | --- |
| 1,690 | 0 | 0 | 0 | -0.962 |

### Item 2: five-minute medians (D3, arterial-line cases)

| Comparison | Subset | n | ref_flag | comp_flag | flag_to_not | not_to_flag | reclass_prop | net_diff | net_lo | net_hi | kappa | near_n | near_flag_to_not | near_not_to_flag |
|---|---|---|---|---|---|---|---|---|---|---|---|---|---|---|
| Specification at full resolution vs five-minute medians (start at minute 0) | Arterial line | 534 | 248 | 186 | 65 | 3 | 0.127 | -0.116 | -0.146 | -0.090 | 0.740 | 93 | 21 | 2 |
| Specification at full resolution vs five-minute medians (start at minute 1) | Arterial line | 534 | 248 | 190 | 63 | 5 | 0.127 | -0.109 | -0.137 | -0.079 | 0.740 | 93 | 20 | 4 |
| Specification at full resolution vs five-minute medians (start at minute 2) | Arterial line | 534 | 248 | 183 | 67 | 2 | 0.129 | -0.122 | -0.152 | -0.094 | 0.736 | 93 | 20 | 2 |
| Specification at full resolution vs five-minute medians (start at minute 3) | Arterial line | 534 | 248 | 184 | 65 | 1 | 0.124 | -0.120 | -0.148 | -0.092 | 0.747 | 93 | 21 | 1 |
| Specification at full resolution vs five-minute medians (start at minute 4) | Arterial line | 534 | 248 | 182 | 68 | 2 | 0.131 | -0.124 | -0.154 | -0.096 | 0.732 | 93 | 22 | 2 |

### Item 3: each of the eight combinations against the specification combination

| Comparison | Subset | n | ref_flag | comp_flag | flag_to_not | not_to_flag | reclass_prop | net_diff | net_lo | net_hi | kappa | near_n | near_flag_to_not | near_not_to_flag |
|---|---|---|---|---|---|---|---|---|---|---|---|---|---|---|
| f_eng_5_0 vs specification combination | Arterial line | 534 | 248 | 176 | 75 | 3 | 0.146 | -0.135 | -0.165 | -0.107 | 0.701 | 93 | 25 | 1 |
| f_eng_5_full vs specification combination | Arterial line | 534 | 248 | 246 | 11 | 9 | 0.037 | -0.004 | -0.021 | 0.011 | 0.925 | 93 | 8 | 5 |
| f_eng_15_0 vs specification combination | Arterial line | 534 | 248 | 176 | 75 | 3 | 0.146 | -0.135 | -0.167 | -0.103 | 0.701 | 93 | 25 | 1 |
| f_eng_15_full vs specification combination | Arterial line | 534 | 248 | 254 | 9 | 15 | 0.045 | 0.011 | -0.006 | 0.030 | 0.910 | 93 | 7 | 9 |
| f_spec_5_0 vs specification combination | Arterial line | 534 | 248 | 186 | 65 | 3 | 0.127 | -0.116 | -0.144 | -0.088 | 0.740 | 93 | 21 | 2 |
| f_spec_5_full vs specification combination | Arterial line | 534 | 248 | 248 | 0 | 0 | 0.000 | 0.000 | 0.000 | 0.000 | 1 | 93 | 0 | 0 |
| f_spec_15_0 vs specification combination | Arterial line | 534 | 248 | 187 | 64 | 3 | 0.125 | -0.114 | -0.144 | -0.088 | 0.744 | 93 | 21 | 2 |
| f_spec_15_full vs specification combination | Arterial line | 534 | 248 | 248 | 0 | 0 | 0.000 | 0.000 | 0.000 | 0.000 | 1 | 93 | 0 | 0 |

### Item 3: the 12 paths that change one rule at a time

| Comparison | Subset | n | ref_flag | comp_flag | flag_to_not | not_to_flag | reclass_prop | net_diff | net_lo | net_hi | kappa | near_n | near_flag_to_not | near_not_to_flag |
|---|---|---|---|---|---|---|---|---|---|---|---|---|---|---|
| f_eng_5_0 → f_eng_5_full | Arterial line | 534 | 176 | 246 | 1 | 71 | 0.135 | 0.131 | 0.103 | 0.161 | 0.723 | 93 | 1 | 22 |
| f_eng_5_0 → f_eng_15_0 | Arterial line | 534 | 176 | 176 | 0 | 0 | 0.000 | 0.000 | 0.000 | 0.000 | 1 | 93 | 0 | 0 |
| f_eng_5_0 → | Arterial line | 534 | 176 | 186 | 7 | 17 | 0.045 | 0.019 | 0.002 | 0.037 | 0.900 | 93 | 0 | 5 |

| Comparison | Subset | n | ref_flag | comp_flag | flag_to_not | not_to_flag | reclass_prop | net_diff | net_lo | net_hi | kappa | near_n | near_flag_to_not | near_not_to_flag |
|---|---|---|---|---|---|---|---|---|---|---|---|---|---|---|
| f_spec_5_0 | | | | | | | | | | | | | | |
| f_eng_5_full → f_eng_15_full | Arterial line | 534 | 246 | 254 | 0 | 8 | 0.015 | 0.015 | 0.006 | 0.026 | 0.970 | 93 | 0 | 5 |
| f_eng_5_full → f_spec_5_full | Arterial line | 534 | 246 | 248 | 9 | 11 | 0.037 | 0.004 | -0.013 | 0.021 | 0.925 | 93 | 5 | 8 |
| f_eng_15_0 → f_eng_15_full | Arterial line | 534 | 176 | 254 | 1 | 79 | 0.150 | 0.146 | 0.118 | 0.176 | 0.695 | 93 | 1 | 27 |
| f_eng_15_0 → f_spec_15_0 | Arterial line | 534 | 176 | 187 | 7 | 18 | 0.047 | 0.021 | 0.002 | 0.039 | 0.896 | 93 | 0 | 5 |
| f_eng_15_full → f_spec_15_full | Arterial line | 534 | 254 | 248 | 15 | 9 | 0.045 | -0.011 | -0.030 | 0.007 | 0.910 | 93 | 9 | 7 |
| f_spec_5_0 → f_spec_5_full | Arterial line | 534 | 186 | 248 | 3 | 65 | 0.127 | 0.116 | 0.088 | 0.144 | 0.740 | 93 | 2 | 21 |
| f_spec_5_0 → f_spec_15_0 | Arterial line | 534 | 186 | 187 | 0 | 1 | 0.002 | 0.002 | 0.000 | 0.006 | 0.996 | 93 | 0 | 0 |
| f_spec_5_full → f_spec_15_full | Arterial line | 534 | 248 | 248 | 0 | 0 | 0.000 | 0.000 | 0.000 | 0.000 | 1 | 93 | 0 | 0 |
| f_spec_15_0 → f_spec_15_full | Arterial line | 534 | 187 | 248 | 3 | 64 | 0.125 | 0.114 | 0.084 | 0.144 | 0.744 | 93 | 2 | 21 |

#### Item 4: bounds from H and U (flagged regardless, not flagged regardless, indeterminate)

| Rule | Subset | Boundary | n | Flagged regardless | Not flagged regardless | Indeterminate | Proportion indeterminate | Flagged proportion, lower bound | Flagged proportion, upper bound |
|---|---|---|---|---|---|---|---|---|---|
| Engine combination | All | >15 | 1,690 | 516 | 672 | 502 | 0.297 | 0.305 | 0.602 |
| Engine combination | All | ≥15 | 1,690 | 550 | 645 | 495 | 0.293 | 0.325 | 0.618 |
| Specification combination | All | >15 | 1,690 | 488 | 880 | 322 | 0.191 | 0.289 | 0.479 |
| Specification combination | All | ≥15 | 1,690 | 525 | 835 | 330 | 0.195 | 0.311 | 0.506 |
| Engine combination | Arterial line | >15 | 534 | 254 | 5 | 275 | 0.515 | 0.476 | 0.991 |
| Engine combination | Arterial line | ≥15 | 534 | 262 | 5 | 267 | 0.500 | 0.491 | 0.991 |
| Specification combination | Arterial line | >15 | 534 | 248 | 245 | 41 | 0.077 | 0.464 | 0.541 |
| Specification combination | Arterial line | ≥15 | 534 | 256 | 230 | 48 | 0.090 | 0.479 | 0.569 |
| Engine combination | Other | >15 | 1,156 | 262 | 667 | 227 | 0.196 | 0.227 | 0.423 |
| Engine combination | Other | ≥15 | 1,156 | 288 | 640 | 228 | 0.197 | 0.249 | 0.446 |
| Specification combination | Other | >15 | 1,156 | 240 | 635 | 281 | 0.243 | 0.208 | 0.451 |
| Specification combination | Other | ≥15 | 1,156 | 269 | 605 | 282 | 0.244 | 0.233 | 0.477 |
| Specification combination, five-minute medians (start 0) | Arterial line | >15 | 534 | 186 | 245 | 103 | 0.193 | 0.348 | 0.541 |
| Specification combination, five-minute medians (start 0) | Arterial line | ≥15 | 534 | 203 | 229 | 102 | 0.191 | 0.380 | 0.571 |
| Specification combination, five-minute medians (start 1) | Arterial line | >15 | 534 | 190 | 251 | 93 | 0.174 | 0.356 | 0.530 |
| Specification combination, five-minute medians (start 1) | Arterial line | ≥15 | 534 | 203 | 236 | 95 | 0.178 | 0.380 | 0.558 |
| Specification combination, five-minute medians (start 2) | Arterial line | >15 | 534 | 183 | 250 | 101 | 0.189 | 0.343 | 0.532 |
| Specification combination, five-minute medians (start 2) | Arterial line | ≥15 | 534 | 200 | 238 | 96 | 0.180 | 0.375 | 0.554 |

| Rule | Subset | Boundary | n | Flagged regardless | Not flagged regardless | Indeterminate | Proportion indeterminate | Flagged proportion, lower bound | Flagged proportion, upper bound |
|---|---|---|---|---|---|---|---|---|---|
| Specification combination, five-minute medians (start 3) | Arterial line | >15 | 534 | 184 | 252 | 98 | 0.184 | 0.345 | 0.528 |
| Specification combination, five-minute medians (start 3) | Arterial line | ≥15 | 534 | 197 | 245 | 92 | 0.172 | 0.369 | 0.541 |
| Specification combination, five-minute medians (start 4) | Arterial line | >15 | 534 | 182 | 251 | 101 | 0.189 | 0.341 | 0.530 |
| Specification combination, five-minute medians (start 4) | Arterial line | ≥15 | 534 | 202 | 236 | 96 | 0.180 | 0.378 | 0.558 |
| f_eng_5_0 | Arterial line | >15 | 534 | 176 | 24 | 334 | 0.625 | 0.330 | 0.955 |
| f_eng_5_0 | Arterial line | ≥15 | 534 | 216 | 14 | 304 | 0.569 | 0.404 | 0.974 |
| f_eng_5_full | Arterial line | >15 | 534 | 246 | 32 | 256 | 0.479 | 0.461 | 0.940 |
| f_eng_5_full | Arterial line | ≥15 | 534 | 253 | 25 | 256 | 0.479 | 0.474 | 0.953 |
| f_eng_15_0 | Arterial line | >15 | 534 | 176 | 24 | 334 | 0.625 | 0.330 | 0.955 |
| f_eng_15_0 | Arterial line | ≥15 | 534 | 216 | 14 | 304 | 0.569 | 0.404 | 0.974 |
| f_eng_15_full | Arterial line | >15 | 534 | 254 | 44 | 236 | 0.442 | 0.476 | 0.918 |
| f_eng_15_full | Arterial line | ≥15 | 534 | 262 | 31 | 241 | 0.451 | 0.491 | 0.942 |
| f_spec_5_0 | Arterial line | >15 | 534 | 186 | 245 | 103 | 0.193 | 0.348 | 0.541 |
| f_spec_5_0 | Arterial line | ≥15 | 534 | 203 | 229 | 102 | 0.191 | 0.380 | 0.571 |
| f_spec_5_full | Arterial line | >15 | 534 | 248 | 245 | 41 | 0.077 | 0.464 | 0.541 |
| f_spec_5_full | Arterial line | ≥15 | 534 | 256 | 230 | 48 | 0.090 | 0.479 | 0.569 |
| f_spec_15_0 | Arterial line | >15 | 534 | 187 | 263 | 84 | 0.157 | 0.350 | 0.507 |
| f_spec_15_0 | Arterial line | ≥15 | 534 | 204 | 247 | 83 | 0.155 | 0.382 | 0.537 |
| f_spec_15_full | Arterial line | >15 | 534 | 248 | 280 | 6 | 0.011 | 0.464 | 0.476 |
| f_spec_15_full | Arterial line | ≥15 | 534 | 257 | 270 | 7 | 0.013 | 0.481 | 0.494 |

#### Item 5: by monitoring modality

| Monitoring | n | Flagged under specification, >15 | Proportion, >15 | Flagged under specification, ≥15 | Proportion, ≥15 |
| --- | --- | --- | --- | --- | --- |
| Other | 1,156 | 240 | 0.208 | 269 | 0.233 |
| Arterial line | 534 | 248 | 0.464 | 256 | 0.479 |

VitalDB (primary population, n = 1,363)

| Cases | Specification window undefined | Arterial line | Cases with records not on whole minutes |
| --- | --- | --- | --- |
| 1,363 | 0 | 745 | 0 |

### Item 1: specification combination vs engine combination

| Comparison | Subset | n | ref_flag | comp_flag | flag_to_not | not_to_flag | reclass_prop | net_diff | net_lo | net_hi | kappa | near_n | near_flag_to_not | near_not_to_flag |
|---|---|---|---|---|---|---|---|---|---|---|---|---|---|---|
| Engine >15 vs specification >15 | All | 1,363 | 490 | 475 | 23 | 8 | 0.023 | -0.011 | -0.019 | -0.003 | 0.950 | 336 | 18 | 7 |
| Engine ≥15 vs specification ≥15 (sensitivity) | All | 1,363 | 511 | 509 | 13 | 11 | 0.018 | -0.001 | -0.008 | 0.005 | 0.962 | 336 | 11 | 8 |
| Engine >15 vs specification >15 (each source carried forward first, then the higher value) | All | 1,363 | 490 | 451 | 45 | 6 | 0.037 | -0.029 | -0.040 | -0.019 | 0.917 | 336 | 38 | 5 |
| Engine >15 vs specification >15 (excluding cases whose first valid MAP in the specification window is <65) | All | 1,294 | 452 | 438 | 22 | 8 | 0.023 | -0.011 | -0.019 | -0.002 | 0.949 | 319 | 17 | 7 |
| Engine >15 vs specification >15 | Arterial line | 745 | 303 | 293 | 18 | 8 | 0.035 | -0.013 | -0.027 | 0.000 | 0.927 | 187 | 13 | 7 |
| Engine ≥15 vs specification ≥15 (sensitivity) | Arterial line | 745 | 314 | 315 | 10 | 11 | 0.028 | 0.001 | -0.011 | 0.013 | 0.942 | 187 | 8 | 8 |
| Engine >15 vs specification >15 (each source carried forward first, then the higher value) | Arterial line | 745 | 303 | 269 | 40 | 6 | 0.062 | -0.046 | -0.063 | -0.028 | 0.870 | 187 | 33 | 5 |
| Engine >15 vs specification >15 (excluding cases whose first valid MAP in the specification window is <65) | Arterial line | 679 | 266 | 257 | 17 | 8 | 0.037 | -0.013 | -0.028 | 0.001 | 0.922 | 172 | 12 | 7 |
| Engine >15 vs specification >15 | Other | 618 | 187 | 182 | 5 | 0 | 0.008 | -0.008 | -0.016 | -0.002 | 0.981 | 149 | 5 | 0 |
| Engine ≥15 vs specification ≥15 (sensitivity) | Other | 618 | 197 | 194 | 3 | 0 | 0.005 | -0.005 | -0.011 | 0.000 | 0.989 | 149 | 3 | 0 |
| Engine >15 vs specification >15 (each source carried forward first, then the higher value) | Other | 618 | 187 | 182 | 5 | 0 | 0.008 | -0.008 | -0.016 | -0.002 | 0.981 | 149 | 5 | 0 |
| Engine >15 vs specification >15 (excluding cases whose first valid MAP in the specification window is <65) | Other | 615 | 186 | 181 | 5 | 0 | 0.008 | -0.008 | -0.016 | -0.002 | 0.981 | 147 | 5 | 0 |

| n | Specification minus engine minutes, median | P25 | P75 | Mean |
| --- | --- | --- | --- | --- |
| 1,363 | 0 | 0 | 0 | -0.273 |

### Item 2: five-minute medians (D3, arterial-line cases)

| Comparison | Subset | n | ref_flag | comp_flag | flag_to_not | not_to_flag | reclass_prop | net_diff | net_lo | net_hi | kappa | near_n | near_flag_to_not | near_not_to_flag |
|---|---|---|---|---|---|---|---|---|---|---|---|---|---|---|
| Specification at full resolution vs five-minute medians (start at minute 0) | Arterial line | 745 | 293 | 246 | 52 | 5 | 0.077 | -0.063 | -0.082 | -0.044 | 0.835 | 187 | 39 | 5 |
| Specification at full resolution vs five-minute medians (start at minute 1) | Arterial line | 745 | 293 | 244 | 53 | 4 | 0.077 | -0.066 | -0.086 | -0.048 | 0.835 | 187 | 39 | 4 |
| Specification at full resolution vs five-minute medians (start at minute 2) | Arterial line | 745 | 293 | 243 | 55 | 5 | 0.081 | -0.067 | -0.089 | -0.048 | 0.826 | 187 | 37 | 5 |
| Specification at full resolution vs five-minute medians (start at minute 3) | Arterial line | 745 | 293 | 249 | 49 | 5 | 0.072 | -0.059 | -0.078 | -0.040 | 0.844 | 187 | 37 | 5 |
| Specification at full resolution vs five-minute medians (start at minute 4) | Arterial line | 745 | 293 | 252 | 46 | 5 | 0.068 | -0.055 | -0.074 | -0.036 | 0.853 | 187 | 33 | 5 |

### Item 3: each of the eight combinations against the specification combination

| Comparison | Subset | n | ref_flag | comp_flag | flag_to_not | not_to_flag | reclass_prop | net_diff | net_lo | net_hi | kappa | near_n | near_flag_to_not | near_not_to_flag |
|---|---|---|---|---|---|---|---|---|---|---|---|---|---|---|
| f_eng_5_0 vs specification combination | Arterial line | 745 | 293 | 224 | 70 | 1 | 0.095 | -0.093 | -0.114 | -0.072 | 0.792 | 187 | 53 | 1 |
| f_eng_5_full vs specification combination | Arterial line | 745 | 293 | 295 | 9 | 11 | 0.027 | 0.003 | -0.009 | 0.015 | 0.944 | 187 | 7 | 8 |
| f_eng_15_0 vs specification combination | Arterial line | 745 | 293 | 224 | 70 | 1 | 0.095 | -0.093 | -0.114 | -0.071 | 0.792 | 187 | 53 | 1 |
| f_eng_15_full vs specification combination | Arterial line | 745 | 293 | 303 | 8 | 18 | 0.035 | 0.013 | 0.000 | 0.027 | 0.927 | 187 | 7 | 12 |
| f_spec_5_0 vs specification combination | Arterial line | 745 | 293 | 246 | 52 | 5 | 0.077 | -0.063 | -0.083 | -0.046 | 0.835 | 187 | 39 | 5 |
| f_spec_5_full vs specification combination | Arterial line | 745 | 293 | 293 | 0 | 0 | 0.000 | 0.000 | 0.000 | 0.000 | 1 | 187 | 0 | 0 |
| f_spec_15_0 vs specification combination | Arterial line | 745 | 293 | 247 | 51 | 5 | 0.075 | -0.062 | -0.082 | -0.042 | 0.838 | 187 | 38 | 5 |
| f_spec_15_full vs specification combination | Arterial line | 745 | 293 | 298 | 0 | 5 | 0.007 | 0.007 | 0.001 | 0.013 | 0.986 | 187 | 0 | 2 |

### Item 3: the 12 paths that change one rule at a time

| Comparison | Subset | n | ref_flag | comp_flag | flag_to_not | not_to_flag | reclass_prop | net_diff | net_lo | net_hi | kappa | near_n | near_flag_to_not | near_not_to_flag |
|---|---|---|---|---|---|---|---|---|---|---|---|---|---|---|
| f_eng_5_0 → f_eng_5_full | Arterial line | 745 | 224 | 295 | 1 | 72 | 0.098 | 0.095 | 0.075 | 0.117 | 0.786 | 187 | 1 | 54 |
| f_eng_5_0 → f_eng_15_0 | Arterial line | 745 | 224 | 224 | 0 | 0 | 0.000 | 0.000 | 0.000 | 0.000 | 1 | 187 | 0 | 0 |
| f_eng_5_0 → | Arterial line | 745 | 224 | 246 | 0 | 22 | 0.030 | 0.030 | 0.019 | 0.043 | 0.932 | 187 | 0 | 18 |

| Comparison | Subset | n | ref_flag | comp_flag | flag_to_not | not_to_flag | reclass_prop | net_diff | net_lo | net_hi | kappa | near_n | near_flag_to_not | near_not_to_flag |
|---|---|---|---|---|---|---|---|---|---|---|---|---|---|---|
| f_spec_5_0 | | | | | | | | | | | | | | |
| f_eng_5_full → f_eng_15_full | Arterial line | 745 | 295 | 303 | 0 | 8 | 0.011 | 0.011 | 0.004 | 0.019 | 0.978 | 187 | 0 | 4 |
| f_eng_5_full → f_spec_5_full | Arterial line | 745 | 295 | 293 | 11 | 9 | 0.027 | -0.003 | -0.016 | 0.009 | 0.944 | 187 | 8 | 7 |
| f_eng_15_0 → f_eng_15_full | Arterial line | 745 | 224 | 303 | 1 | 80 | 0.109 | 0.106 | 0.083 | 0.129 | 0.765 | 187 | 1 | 58 |
| f_eng_15_0 → f_spec_15_0 | Arterial line | 745 | 224 | 247 | 0 | 23 | 0.031 | 0.031 | 0.020 | 0.044 | 0.929 | 187 | 0 | 19 |
| f_eng_15_full → f_spec_15_full | Arterial line | 745 | 303 | 298 | 14 | 9 | 0.031 | -0.007 | -0.019 | 0.005 | 0.936 | 187 | 10 | 7 |
| f_spec_5_0 → f_spec_5_full | Arterial line | 745 | 246 | 293 | 5 | 52 | 0.077 | 0.063 | 0.044 | 0.083 | 0.835 | 187 | 5 | 39 |
| f_spec_5_0 → f_spec_15_0 | Arterial line | 745 | 246 | 247 | 0 | 1 | 0.001 | 0.001 | 0.000 | 0.004 | 0.997 | 187 | 0 | 1 |
| f_spec_5_full → f_spec_15_full | Arterial line | 745 | 293 | 298 | 0 | 5 | 0.007 | 0.007 | 0.001 | 0.013 | 0.986 | 187 | 0 | 2 |
| f_spec_15_0 → f_spec_15_full | Arterial line | 745 | 247 | 298 | 5 | 56 | 0.082 | 0.068 | 0.048 | 0.089 | 0.824 | 187 | 5 | 40 |

#### Item 4: bounds from H and U (flagged regardless, not flagged regardless, indeterminate)

| Rule | Subset | Boundary | n | Flagged regardless | Not flagged regardless | Indeterminate | Proportion indeterminate | Flagged proportion, lower bound | Flagged proportion, upper bound |
|---|---|---|---|---|---|---|---|---|---|
| Engine combination | All | >15 | 1,363 | 490 | 194 | 679 | 0.498 | 0.360 | 0.858 |
| Engine combination | All | ≥15 | 1,363 | 511 | 190 | 662 | 0.486 | 0.375 | 0.861 |
| Specification combination | All | >15 | 1,363 | 475 | 586 | 302 | 0.222 | 0.348 | 0.570 |
| Specification combination | All | ≥15 | 1,363 | 509 | 584 | 270 | 0.198 | 0.373 | 0.572 |
| Engine combination | Arterial line | >15 | 745 | 303 | 57 | 385 | 0.517 | 0.407 | 0.923 |
| Engine combination | Arterial line | ≥15 | 745 | 314 | 56 | 375 | 0.503 | 0.421 | 0.925 |
| Specification combination | Arterial line | >15 | 745 | 293 | 322 | 130 | 0.174 | 0.393 | 0.568 |
| Specification combination | Arterial line | ≥15 | 745 | 315 | 320 | 110 | 0.148 | 0.423 | 0.570 |
| Engine combination | Other | >15 | 618 | 187 | 137 | 294 | 0.476 | 0.303 | 0.778 |
| Engine combination | Other | ≥15 | 618 | 197 | 134 | 287 | 0.464 | 0.319 | 0.783 |
| Specification combination | Other | >15 | 618 | 182 | 264 | 172 | 0.278 | 0.294 | 0.573 |
| Specification combination | Other | ≥15 | 618 | 194 | 264 | 160 | 0.259 | 0.314 | 0.573 |
| Specification combination, five-minute medians (start 0) | Arterial line | >15 | 745 | 246 | 271 | 228 | 0.306 | 0.330 | 0.636 |
| Specification combination, five-minute medians (start 0) | Arterial line | ≥15 | 745 | 277 | 271 | 197 | 0.264 | 0.372 | 0.636 |
| Specification combination, five-minute medians (start 1) | Arterial line | >15 | 745 | 244 | 271 | 230 | 0.309 | 0.328 | 0.636 |
| Specification combination, five-minute medians (start 1) | Arterial line | ≥15 | 745 | 283 | 271 | 191 | 0.256 | 0.380 | 0.636 |
| Specification combination, five-minute medians (start 2) | Arterial line | >15 | 745 | 243 | 272 | 230 | 0.309 | 0.326 | 0.635 |
| Specification combination, five-minute medians (start 2) | Arterial line | ≥15 | 745 | 292 | 271 | 182 | 0.244 | 0.392 | 0.636 |

| Rule | Subset | Boundary | n | Flagged regardless | Not flagged regardless | Indeterminate | Proportion indeterminate | Flagged proportion, lower bound | Flagged proportion, upper bound |
|---|---|---|---|---|---|---|---|---|---|
| Specification combination, five-minute medians (start 3) | Arterial line | >15 | 745 | 249 | 256 | 240 | 0.322 | 0.334 | 0.656 |
| Specification combination, five-minute medians (start 3) | Arterial line | ≥15 | 745 | 291 | 256 | 198 | 0.266 | 0.391 | 0.656 |
| Specification combination, five-minute medians (start 4) | Arterial line | >15 | 745 | 252 | 267 | 226 | 0.303 | 0.338 | 0.642 |
| Specification combination, five-minute medians (start 4) | Arterial line | ≥15 | 745 | 288 | 267 | 190 | 0.255 | 0.387 | 0.642 |
| f_eng_5_0 | Arterial line | >15 | 745 | 224 | 106 | 415 | 0.557 | 0.301 | 0.858 |
| f_eng_5_0 | Arterial line | ≥15 | 745 | 289 | 105 | 351 | 0.471 | 0.388 | 0.859 |
| f_eng_5_full | Arterial line | >15 | 745 | 295 | 168 | 282 | 0.379 | 0.396 | 0.774 |
| f_eng_5_full | Arterial line | ≥15 | 745 | 308 | 168 | 269 | 0.361 | 0.413 | 0.774 |
| f_eng_15_0 | Arterial line | >15 | 745 | 224 | 106 | 415 | 0.557 | 0.301 | 0.858 |
| f_eng_15_0 | Arterial line | ≥15 | 745 | 289 | 105 | 351 | 0.471 | 0.388 | 0.859 |
| f_eng_15_full | Arterial line | >15 | 745 | 303 | 292 | 150 | 0.201 | 0.407 | 0.608 |
| f_eng_15_full | Arterial line | ≥15 | 745 | 314 | 269 | 162 | 0.217 | 0.421 | 0.639 |
| f_spec_5_0 | Arterial line | >15 | 745 | 246 | 271 | 228 | 0.306 | 0.330 | 0.636 |
| f_spec_5_0 | Arterial line | ≥15 | 745 | 277 | 271 | 197 | 0.264 | 0.372 | 0.636 |
| f_spec_5_full | Arterial line | >15 | 745 | 293 | 322 | 130 | 0.174 | 0.393 | 0.568 |
| f_spec_5_full | Arterial line | ≥15 | 745 | 315 | 320 | 110 | 0.148 | 0.423 | 0.570 |
| f_spec_15_0 | Arterial line | >15 | 745 | 247 | 299 | 199 | 0.267 | 0.332 | 0.599 |
| f_spec_15_0 | Arterial line | ≥15 | 745 | 278 | 298 | 169 | 0.227 | 0.373 | 0.600 |
| f_spec_15_full | Arterial line | >15 | 745 | 298 | 443 | 4 | 0.005 | 0.400 | 0.405 |
| f_spec_15_full | Arterial line | ≥15 | 745 | 317 | 423 | 5 | 0.007 | 0.426 | 0.432 |

#### Item 5: by monitoring modality

| Monitoring | n | Flagged under specification, >15 | Proportion, >15 | Flagged under specification, ≥15 | Proportion, ≥15 |
|---|---|---|---|---|---|
| Other | 618 | 182 | 0.294 | 194 | 0.314 |
| Arterial line | 745 | 293 | 0.393 | 315 | 0.423 |

#### Item 6: the databases side by side (R0, population C and VitalDB)

| Item | Comparison | Subset | est_R0 | est_C | est_VDB |
|---|---|---|---|---|---|
| item1 | Engine >15 vs specification >15 | All | -0.0082 (-0.0192 to 0.0028) | -0.0166 (-0.0243 to -0.0089) | -0.0110 (-0.0191 to -0.0029) |
| item1 | Engine >15 vs specification >15 | Other | -0.0122 (-0.0244 to -0.0024) | -0.0190 (-0.0268 to -0.0112) | -0.0081 (-0.0162 to -0.0016) |
| item1 | Engine >15 vs specification >15 | Arterial line | -0.0031 (-0.0250 to 0.0187) | -0.0112 (-0.0300 to 0.0056) | -0.0134 (-0.0268 to 0.0000) |
| item1 | Engine >15 vs specification >15 (each source carried forward first, then the higher value) | All | -0.0288 (-0.0439 to -0.0137) | -0.0432 (-0.0538 to -0.0325) | -0.0286 (-0.0396 to -0.0191) |
| item1 | Engine >15 vs specification >15 (each source carried forward first, then the higher value) | Other | -0.0122 (-0.0244 to -0.0024) | -0.0190 (-0.0268 to -0.0112) | -0.0081 (-0.0162 to -0.0016) |
| item1 | Engine >15 vs specification >15 (each source carried forward first, then the higher value) | Arterial line | -0.0500 (-0.0844 to -0.0187) | -0.0955 (-0.1236 to -0.0693) | -0.0456 (-0.0631 to -0.0282) |
| item1 | Engine >15 vs specification >15 (excluding cases whose first valid MAP in the specification window is <65) | All | -0.0057 (-0.0170 to 0.0043) | -0.0134 (-0.0213 to -0.0061) | -0.0108 (-0.0193 to -0.0023) |
| item1 | Engine >15 vs specification >15 (excluding cases whose first valid MAP in the specification window is <65) | Other | -0.0122 (-0.0244 to -0.0024) | -0.0174 (-0.0252 to -0.0104) | -0.0081 (-0.0163 to -0.0016) |
| item1 | Engine >15 vs specification >15 (excluding cases whose first valid MAP in the specification window is <65) | Arterial line | 0.0034 (-0.0169 to 0.0236) | -0.0040 (-0.0222 to 0.0141) | -0.0133 (-0.0280 to 0.0015) |
| item1 | Engine ≥15 vs specification ≥15 (sensitivity) | All | -0.0096 (-0.0205 to 0.0014) | -0.0148 (-0.0225 to -0.0077) | -0.0015 (-0.0081 to 0.0051) |
| item1 | Engine ≥15 vs specification ≥15 (sensitivity) | Other | -0.0049 (-0.0122 to 0.0000) | -0.0164 (-0.0242 to -0.0095) | -0.0049 (-0.0113 to 0.0000) |
| item1 | Engine ≥15 vs specification ≥15 (sensitivity) | Arterial line | -0.0156 (-0.0406 to 0.0062) | -0.0112 (-0.0300 to 0.0056) | 0.0013 (-0.0107 to 0.0134) |
| item2 | Specification at full resolution vs five-minute medians (start at minute 0) | Arterial line | -0.1031 (-0.1375 to -0.0688) | -0.1161 (-0.1461 to -0.0899) | -0.0631 (-0.0819 to -0.0443) |

| Item | Comparison | Subset | est_R0 | est_C | est_VDB |
| --- | --- | --- | --- | --- | --- |
| item2 | Specification at full resolution vs five-minute medians (start at minute 1) | Arterial line | -0.1062 (-0.1407 to -0.0750) | -0.1086 (-0.1368 to -0.0787) | -0.0658 (-0.0859 to -0.0483) |
| item2 | Specification at full resolution vs five-minute medians (start at minute 2) | Arterial line | -0.1031 (-0.1375 to -0.0719) | -0.1217 (-0.1517 to -0.0936) | -0.0671 (-0.0886 to -0.0483) |
| item2 | Specification at full resolution vs five-minute medians (start at minute 3) | Arterial line | -0.1062 (-0.1406 to -0.0719) | -0.1199 (-0.1479 to -0.0918) | -0.0591 (-0.0779 to -0.0403) |
| item2 | Specification at full resolution vs five-minute medians (start at minute 4) | Arterial line | -0.1062 (-0.1406 to -0.0719) | -0.1236 (-0.1536 to -0.0955) | -0.0550 (-0.0738 to -0.0362) |
| item3_paths | f_eng_15_0 → f_eng_15_full | Arterial line | 0.1375 (0.1000 to 0.1781) | 0.1461 (0.1180 to 0.1760) | 0.1060 (0.0832 to 0.1289) |
| item3_paths | f_eng_15_0 → f_spec_15_0 | Arterial line | 0.0344 (0.0125 to 0.0594) | 0.0206 (0.0019 to 0.0393) | 0.0309 (0.0201 to 0.0443) |
| item3_paths | f_eng_15_full → f_spec_15_full | Arterial line | 0.0031 (-0.0187 to 0.0250) | -0.0112 (-0.0300 to 0.0075) | -0.0067 (-0.0188 to 0.0054) |
| item3_paths | f_eng_5_0 → f_eng_15_0 | Arterial line | 0.0000 (0.0000 to 0.0000) | 0.0000 (0.0000 to 0.0000) | 0.0000 (0.0000 to 0.0000) |
| item3_paths | f_eng_5_0 → f_eng_5_full | Arterial line | 0.1344 (0.0969 to 0.1688) | 0.1311 (0.1030 to 0.1610) | 0.0953 (0.0752 to 0.1168) |
| item3_paths | f_eng_5_0 → f_spec_5_0 | Arterial line | 0.0312 (0.0094 to 0.0531) | 0.0187 (0.0019 to 0.0375) | 0.0295 (0.0188 to 0.0430) |
| item3_paths | f_eng_5_full → f_eng_15_full | Arterial line | 0.0031 (0.0000 to 0.0094) | 0.0150 (0.0056 to 0.0262) | 0.0107 (0.0040 to 0.0188) |
| item3_paths | f_eng_5_full → f_spec_5_full | Arterial line | 0.0000 (-0.0188 to 0.0219) | 0.0037 (-0.0131 to 0.0206) | -0.0027 (-0.0161 to 0.0094) |
| item3_paths | f_spec_15_0 → f_spec_15_full | Arterial line | 0.1062 (0.0719 to 0.1406) | 0.1142 (0.0843 to 0.1442) | 0.0685 (0.0483 to 0.0886) |
| item3_paths | f_spec_5_0 → f_spec_15_0 | Arterial line | 0.0031 (0.0000 to 0.0094) | 0.0019 (0.0000 to 0.0056) | 0.0013 (0.0000 to 0.0040) |
| item3_paths | f_spec_5_0 → f_spec_5_full | Arterial line | 0.1031 (0.0719 to 0.1375) | 0.1161 (0.0880 to 0.1442) | 0.0631 (0.0443 to 0.0832) |
| item3_paths | f_spec_5_full → f_spec_15_full | Arterial line | 0.0062 (0.0000 to 0.0156) | 0.0000 (0.0000 to 0.0000) | 0.0067 (0.0013 to 0.0134) |
| item3_vs_spec | f_eng_15_0 vs specification combination | Arterial line | -0.1344 (-0.1719 to -0.1000) | -0.1348 (-0.1667 to -0.1030) | -0.0926 (-0.1141 to -0.0711) |
| item3_vs_spec | f_eng_15_full vs specification | Arterial | 0.0031 (- | 0.0112 (- | 0.0134 |

| Item | Comparison | Subset | est_R0 | est_C | est_VDB |
|---|---|---|---|---|---|
| | combination | line | 0.0187 to 0.0250) | 0.0056 to 0.0300) | (0.0000 to 0.0268) |
| item3_vs_spec | f_eng_5_0 vs specification combination | Arterial line | -0.1344 (-0.1719 to -0.0969) | -0.1348 (-0.1648 to -0.1067) | -0.0926 (-0.1141 to -0.0724) |
| item3_vs_spec | f_eng_5_full vs specification combination | Arterial line | 0.0000 (-0.0219 to 0.0219) | -0.0037 (-0.0206 to 0.0112) | 0.0027 (-0.0094 to 0.0148) |
| item3_vs_spec | f_spec_15_0 vs specification combination | Arterial line | -0.1000 (-0.1344 to -0.0688) | -0.1142 (-0.1442 to -0.0880) | -0.0617 (-0.0819 to -0.0416) |
| item3_vs_spec | f_spec_15_full vs specification combination | Arterial line | 0.0062 (0.0000 to 0.0156) | 0.0000 (0.0000 to 0.0000) | 0.0067 (0.0013 to 0.0134) |
| item3_vs_spec | f_spec_5_0 vs specification combination | Arterial line | -0.1031 (-0.1375 to -0.0719) | -0.1161 (-0.1442 to -0.0880) | -0.0631 (-0.0832 to -0.0456) |
| item3_vs_spec | f_spec_5_full vs specification combination | Arterial line | 0.0000 (0.0000 to 0.0000) | 0.0000 (0.0000 to 0.0000) | 0.0000 (0.0000 to 0.0000) |

| Item | Comparison | Subset | Same direction, R0 and VitalDB | Same direction, C and VitalDB | CIs overlap, R0 and VitalDB | CIs overlap, C and VitalDB |
|---|---|---|---|---|---|---|
| item1 | Engine >15 vs specification >15 | All | Yes | Yes | Yes | Yes |
| item1 | Engine >15 vs specification >15 | Other | Yes | Yes | Yes | Yes |
| item1 | Engine >15 vs specification >15 | Arterial line | Yes | Yes | Yes | Yes |
| item1 | Engine >15 vs specification >15 (each source carried forward first, then the higher value) | All | Yes | Yes | Yes | Yes |
| item1 | Engine >15 vs specification >15 (each source carried forward first, then the higher value) | Other | Yes | Yes | Yes | Yes |
| item1 | Engine >15 vs specification >15 (each source carried forward first, then the higher value) | Arterial line | Yes | Yes | Yes | No |
| item1 | Engine >15 vs specification >15 (excluding cases whose first valid MAP in the specification window is <65) | All | Yes | Yes | Yes | Yes |
| item1 | Engine >15 vs specification >15 (excluding cases whose first valid MAP in the specification window is <65) | Other | Yes | Yes | Yes | Yes |
| item1 | Engine >15 vs specification >15 (excluding cases whose first valid MAP in the specification window is <65) | Arterial line | No | Yes | Yes | Yes |
| item1 | Engine ≥15 vs specification ≥15 (sensitivity) | All | Yes | Yes | Yes | Yes |
| item1 | Engine ≥15 vs specification ≥15 (sensitivity) | Other | Yes | Yes | Yes | Yes |
| item1 | Engine ≥15 vs specification ≥15 (sensitivity) | Arterial line | No | No | Yes | Yes |
| item2 | Specification at full resolution vs five-minute medians (start at minute 0) | Arterial line | Yes | Yes | Yes | No |
| item2 | Specification at full resolution vs five-minute medians (start at minute 1) | Arterial line | Yes | Yes | Yes | Yes |
| item2 | Specification at full resolution vs five-minute medians (start at minute 2) | Arterial line | Yes | Yes | Yes | No |
| item2 | Specification at full resolution vs five-minute medians (start at minute 3) | Arterial line | Yes | Yes | Yes | No |
| item2 | Specification at full resolution vs five-minute medians (start at minute 4) | Arterial line | Yes | Yes | Yes | No |
| item3_paths | f_eng_15_0 → f_eng_15_full | Arterial line | Yes | Yes | Yes | Yes |
| item3_paths | f_eng_15_0 → f_spec_15_0 | Arterial line | Yes | Yes | Yes | Yes |
| item3_paths | f_eng_15_full → f_spec_15_full | Arterial line | No | Yes | Yes | Yes |
| item3_paths | f_eng_5_0 → f_eng_15_0 | Arterial line | Yes | Yes | Yes | Yes |
| item3_paths | f_eng_5_0 → f_eng_5_full | Arterial line | Yes | Yes | Yes | Yes |
| item3_paths | f_eng_5_0 → f_spec_5_0 | Arterial line | Yes | Yes | Yes | Yes |
| item3_paths | f_eng_5_full → f_eng_15_full | Arterial line | Yes | Yes | Yes | Yes |
| item3_paths | f_eng_5_full → f_spec_5_full | Arterial line | No | No | Yes | Yes |
| item3_paths | f_spec_15_0 → f_spec_15_full | Arterial line | Yes | Yes | Yes | Yes |
| item3_paths | f_spec_5_0 → f_spec_15_0 | Arterial line | Yes | Yes | Yes | Yes |
| item3_paths | f_spec_5_0 → f_spec_5_full | Arterial line | Yes | Yes | Yes | No |
| item3_paths | f_spec_5_full → f_spec_15_full | Arterial line | Yes | No | Yes | No |
| item3_vs_spec | f_eng_15_0 vs specification combination | Arterial line | Yes | Yes | Yes | Yes |
| item3_vs_spec | f_eng_15_full vs specification combination | Arterial line | Yes | Yes | Yes | Yes |

| Item | Comparison | Subset | Same direction, R0 and VitalDB | Same direction, C and VitalDB | CIs overlap, R0 and VitalDB | CIs overlap, C and VitalDB |
| --- | --- | --- | --- | --- | --- | --- |
| item3_vs_spec | f_eng_5_0 vs specification combination | Arterial line | Yes | Yes | Yes | Yes |
| item3_vs_spec | f_eng_5_full vs specification combination | Arterial line | No | No | Yes | Yes |
| item3_vs_spec | f_spec_15_0 vs specification combination | Arterial line | Yes | Yes | Yes | No |
| item3_vs_spec | f_spec_15_full vs specification combination | Arterial line | Yes | No | Yes | No |
| item3_vs_spec | f_spec_5_0 vs specification combination | Arterial line | Yes | Yes | Yes | No |
| item3_vs_spec | f_spec_5_full vs specification combination | Arterial line | Yes | Yes | Yes | Yes |

Of the 74 cross-database comparisons, 10 differed in direction.

*Note.* The change of 3.4–4.5 percentage points in the unflagged proportion across all cases in the study cohorts (main text, Results, Rule agreement and determinability) is derived from the counts in Table 2: the net number of arterial-line cases that lost the flag under five-minute median aggregation at the first window start, divided by all cases in the cohort. No confidence interval is reported.

| Cohort | Arterial-line cases | Net cases losing the flag (first window start) | All cases | Percentage points of all cases |
|---|---|---|---|---|
| Confirmation cohort (MOVER) | 534 | 62 | 1,690 | 3.7 |
| Discovery cohort (MOVER) | 320 | 33 | 730 | 4.5 |
| VitalDB | 745 | 47 | 1,363 | 3.4 |

*Note.* Two estimates of aggregation in the same 320 arterial-line patients of the discovery cohort. Table S5.2d of post hoc set 2 (Supplementary File 2, A12.12) reports a net change of -5.9 percentage points (55.6% flagged at full resolution, 49.7% with five-minute medians), whereas Table 2 of the main text reports -10.3 percentage points (56.6% to 46.3%). The two use different rules, as set out below from the code.

| Rule | Table S5.2d (post hoc set 2, item T4; Module A exposures of plan v1.1) | Table 2 (Module M item 2; specification combination) |
|---|---|---|
| Time window | From the earliest to the latest valid arterial reading within the operating-room window | From the earliest valid reading of either source at or after the later of anesthesia start and patient in room, to patient out of room |
| Sources | Arterial readings only | Both sources, the higher value in each minute; only the arterial series is aggregated, cuff values unchanged |
| Timestamps | Exact timestamps (readings at the same timestamp combined) | Each timestamp assigned to the minute in which it falls |
| Carry-forward at full resolution | Each arterial reading extends to the next reading, at most 2 minutes | Each value carried forward to the next value, at most 5 minutes |
| Valid five-minute window | Arterial series observed for at least 240 of the 300 seconds (readings extending at most 120 seconds) and at least one reading; the median covers only its own window; grid from the earliest valid arterial reading | The same rule; grid from the start of the specification window, rounded down to the minute; minutes outside valid median windows are covered by cuff values within their 5-minute carry-forward |
| Indicator | ≥15 minutes with MAP <65 mmHg | >15 minutes with MAP <65 mmHg |

*Sources: the plan of post hoc set 2 (public code repository: protocol/U24_clinical_impact_plan.md, item T4) and its code (public code repository: R/U24_clinical_impact.R, lines 166–175, which take the full-resolution series R1 and the five-minute medians D3 of Module A as built by public code repository: U5_moduleA_versions.R and U_moduleA_engine.R); Module M: public code repository: R/U28_lib_m.R, lines 15–21, 72–75, 95–104 and 160–165; the internal code-facts report U27c (Module A window, carry-forward and validity rule).*

**Figure S11.1a.** The 15-minute indicator (>15 minutes) under the eight combinations of source rule ("invasive only": the research-engine source rule applied within the specification window, that is, the invasive source for the whole case when it has at least 10 valid invasive readings there and the cuff otherwise; or higher value), carry-forward limit (15 or 5 minutes) and resolution (recorded readings or offline five-minute median aggregation), in arterial-line cases of each cohort (n shown in each panel). The point is the proportion flagged ($H > 15$ minutes); the bar extends to the proportion that would be flagged if all uncovered minutes $U$ were below 65 mmHg ($H + U > 15$). The bar shows the possible range under the rules in use; it is not a confidence interval or a bound on physiological hypotension. $U$ includes time left uncovered because a source rule discards available cuff readings. The specification combination (higher value, 5 minutes, recorded readings) is highlighted.

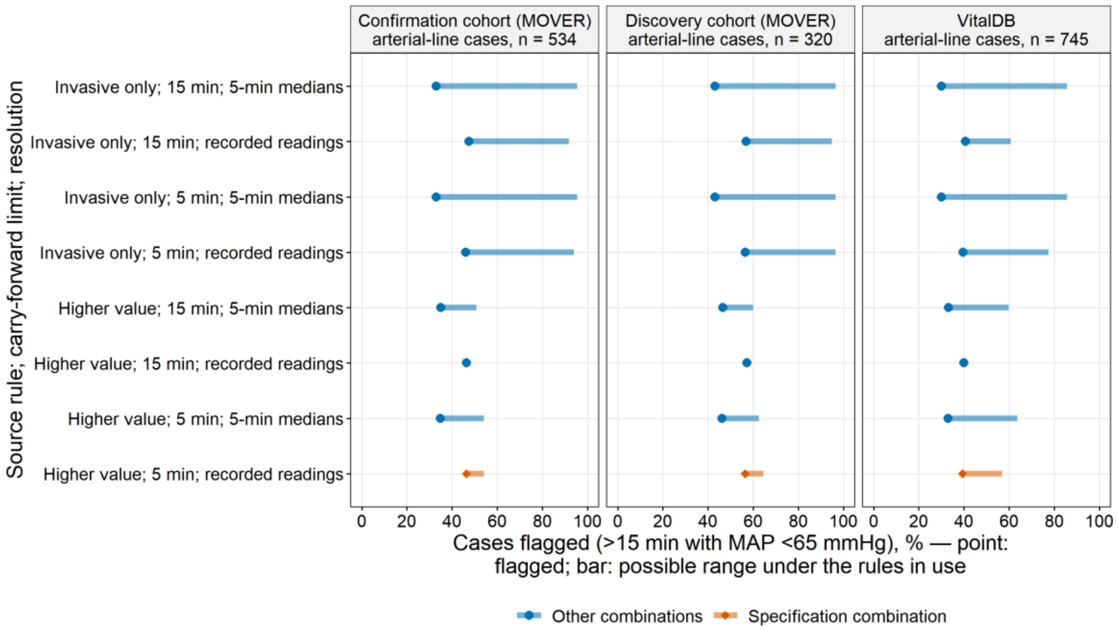



**Table S11.1a. Post hoc 95% confidence intervals for kappa and for the difference between the two orders of combining sources (Supplement S2.10; tag f19-a-r1).**

| Quantity | Subset | Confirmation cohort (population C) | Discovery cohort (R0) | VitalDB |
| --- | --- | --- | --- | --- |
| Kappa (95% CI): engine >15 vs specification >15 (item 1) | All | 0.935 (0.915 to 0.952) | 0.947 (0.923 to 0.970) | 0.950 (0.933 to 0.968) |

| Quantity | Subset | Confirmation cohort (population C) | Discovery cohort (R0) | VitalDB |
|---|---|---|---|---|
| Kappa (95% CI): engine ≥15 vs specification ≥15, sensitivity analysis (item 1) | All | 0.941 (0.923 to 0.958) | 0.951 (0.926 to 0.974) | 0.962 (0.947 to 0.977) |
| Kappa (95% CI): engine >15 vs specification >15 under the 2020 public rules (Supplement S11.4) | All | 0.916 (0.894 to 0.937) | 0.911 (0.879 to 0.941) | 0.946 (0.927 to 0.963) |
| Kappa (95% CI): specification at full resolution vs five-minute medians, start at minute 0 (item 2) | Arterial line | 0.740 (0.683 to 0.793) | 0.796 (0.729 to 0.863) | 0.835 (0.797 to 0.872) |
| Flagged with sources combined first / with each source carried forward first, n (flagged → not flagged; not flagged → flagged) | All | 488 / 443 (45; 0) | 265 / 250 (15; 0) | 475 / 451 (24; 0) |
| Each source carried forward first minus sources combined first, percentage points (95% CI) | All | −2.7 (−3.4 to −2.0) | −2.1 (−3.2 to −1.1) | −1.8 (−2.5 to −1.1) |
| Flagged with sources combined first / with each source carried forward first, n (flagged → not flagged; not flagged → flagged) | Arterial line | 248 / 203 (45; 0) | 181 / 166 (15; 0) | 293 / 269 (24; 0) |
| Each source carried forward first minus sources combined first, percentage points (95% CI) | Arterial line | −8.4 (−11.0 to −6.2) | −4.7 (−7.2 to −2.5) | −3.2 (−4.4 to −2.0) |

*Post hoc, exposure data only (Supplement S2.10). Kappa: percentile intervals from the same 2,000 patient-level bootstrap resamples, with the same seeds and frozen functions, that gave the net-difference intervals of items 1 and 2 above and of Supplement S11.4; the recomputed net-difference limits equaled the stored values, and kappa was defined in every resample. The kappa point estimates are those of the frozen outputs. The row for the 2020 public rules uses population C after the baseline exclusion of the 2020 version (n = 1,689; Supplement S11.4). Order of combining sources: percentile intervals from 2,000 new patient-level resamples (seed 20261207); every reclassified case was flagged when sources were combined first and not flagged in the other order. Each difference equals the difference between the two corresponding rows of item 1 (specification with and without each source carried forward first). n: population C 1,690 (arterial line 534); R0 730 (320); VitalDB 1,363 (745).*

#### S11.2 Post-registration checks (U29b; tag u29b-checks-r1)

Post-registration checks (U29b, post hoc; tag u29b-checks-r1), from code and exposure data only; no frozen file changed. Conclusions:

| Check | Conclusion (from the full text) |
|---|---|
| B1. Blood-pressure records not on whole minutes | Reference row against the meta of the real run of the frozen code: R0 51 cases vs 51 cases; population C 104 cases vs 104 cases: **same**. |
| B2. Code path of the assignment to minutes on the specification side | The specification side of R0 and of population C follows the same code path (`fl = TRUE`), and assignment to minutes is applied to both; VitalDB is not floored (its readings are already per-minute medians). |
| B3. Bootstrap failures in Module L | Failed resamples are discarded, not redrawn (2,000 resamples, fixed seed); CIs come from successful resamples only; reasons for failure are not logged. |
| B4. Sign of ΔAIC in secondary analysis 3 | ΔAIC = AIC(≥30-minute indicator) − AIC(linear minutes); a negative value means that the indicator fits better. U29 results: O2 −2.823, O4 −1.352. |
| B5. Rows of item 6 with an estimate of exactly zero | Of the 37 rows, those recorded as different in direction: R0 and VitalDB 5, population C and VitalDB 5 (10 in total): 4 because one estimate is exactly 0, and 6 in which neither is 0 and the directions are truly opposite. |

Full text: Supplementary File 2, A12.17.

#### S11.3 Decomposition of the aggregation effect (post hoc)

*Note.* Five-minute-median values in this section were updated after the correction described in Supplement S2 (tag u42-d3fix-r1).

Post hoc and descriptive, using exposure data only (plan, public code repository: protocol/U30_plan.md, committed before running; tags u30-plan-r1 and u30-r1; two independent runs byte-identical). This analysis describes how much hypotension the algorithm records and at which step classification changes under five-minute median aggregation; it does not say which classification is physiologically true. Original registered outputs are archived; median-branch values shown here incorporate correction u42-d3fix-r1.

**Decomposition of the effect of five-minute median aggregation (U30, post hoc; exposure data only).**

| | Discovery cohort (MOVER, n = 320) | Confirmation cohort (MOVER, n = 534) | VitalDB (n = 745) |
|---|---|---|---|
| **A. Cases: full resolution (rows) × five-minute medians (columns), >15 minutes** | | | |
| flagged regardless → flagged regardless | 148 | 183 | 241 |
| flagged regardless → indeterminate | 22 | 48 | 47 |
| flagged regardless → not flagged regardless | 11 | 17 | 5 |
| indeterminate → flagged regardless | 0 | 2 | 5 |

| | Discovery cohort (MOVER, n = 320) | Confirmation cohort (MOVER, n = 534) | VitalDB (n = 745) |
|---|---|---|---|
| indeterminate → indeterminate | 21 | 33 | 112 |
| indeterminate → not flagged regardless | 5 | 6 | 13 |
| not flagged regardless → flagged regardless | 0 | 1 | 0 |
| not flagged regardless → indeterminate | 9 | 22 | 69 |
| not flagged regardless → not flagged regardless | 104 | 222 | 253 |
| *Same, ≥15 minutes (sensitivity): flagged regardless → not flagged regardless / indeterminate* | | | |
| flagged regardless → indeterminate (≥15) | 21 | 42 | 47 |
| flagged regardless → not flagged regardless (≥15) | 8 | 17 | 6 |
| **B. Time ledger, minutes summed over patients (B below 65; N covered, not below 65; U uncovered)** | | | |
| B → B: total minutes; per patient mean; median (IQR) | 7389.0; 23.1; 9.5 (3.0–30.0) | 9152.0; 17.1; 7.0 (0.0–21.0) | 9935.0; 13.3; 6.0 (0.0–18.0) |
| B → N: total minutes; per patient mean; median (IQR) | 3731.0; 11.7; 8.0 (3.0–17.0) | 4575.0; 8.6; 5.0 (2.0–12.8) | 3806.0; 5.1; 4.0 (2.0–7.0) |
| B → U: total minutes; per patient mean; median (IQR) | 702.0; 2.2; 0.0 (0.0–0.0) | 414.0; 0.8; 0.0 (0.0–0.0) | 242.0; 0.3; 0.0 (0.0–0.0) |
| N → B: total minutes; per patient mean; median (IQR) | 1783.0; 5.6; 2.0 (0.0–8.0) | 2137.0; 4.0; 2.0 (0.0–5.0) | 2237.0; 3.0; 2.0 (0.0–4.0) |
| N → N: total minutes; per patient mean; median (IQR) | 140688.0; 439.6; 426.0 (289.8–585.2) | 212938.0; 398.8; 366.5 (244.5–514.5) | 176502.1; 236.9; 231.0 (177.0–284.0) |
| N → U: total minutes; per patient mean; median (IQR) | 5273.0; 16.5; 4.0 (2.0–5.0) | 4896.0; 9.2; 3.0 (1.0–5.0) | 2992.6; 4.0; 4.0 (3.0–5.0) |
| U → B: total minutes; per patient mean; median (IQR) | 4.0; 0.0; 0.0 (0.0–0.0) | 6.0; 0.0; 0.0 (0.0–0.0) | 1.0; 0.0; 0.0 (0.0–0.0) |
| U → N: total minutes; per patient mean; median (IQR) | 27.0; 0.1; 0.0 (0.0–0.0) | 35.0; 0.1; 0.0 (0.0–0.0) | 4.0; 0.0; 0.0 (0.0–0.0) |
| U → U: total minutes; per patient mean; median (IQR) | 2434.0; 7.6; 2.0 (0.0–5.0) | 2942.0; 5.5; 1.0 (0.0–5.0) | 4370.9; 5.9; 5.4 (5.0–5.9) |
| Minutes below 65 lost on aggregation (B → non-B) | 4433.0 | 4989.0 | 4048.0 |
| b1 median: a valid median ≥65 was used | 3644.0 (82.2%) | 4455.0 (89.3%) | 3604.0 (89.0%) |
| b2a source, valid window: a higher cuff value ≥65 was used | 0.0 (0.0%) | 0.0 (0.0%) | 0.0 (0.0%) |
| b2b source, invalid window: filled by a cuff value ≥65 | 87.0 (2.0%) | 120.0 (2.4%) | 202.0 (5.0%) |
| b3 validity: invalid window, no cuff value (uncovered) | 702.0 (15.8%) | 414.0 (8.3%) | 242.0 (6.0%) |
| b4 other | 0.0 (0.0%) | 0.0 (0.0%) | 0.0 (0.0%) |
| validity rule in total (b2b + b3) | 789.0 (17.8%) | 534.0 (10.7%) | 444.0 (11.0%) |
| Reverse direction: minutes not below 65 at full resolution but below 65 after | 1787.0 | 2143.0 | 2238.0 |

| | Discovery cohort (MOVER, n = 320) | Confirmation cohort (MOVER, n = 534) | VitalDB (n = 745) |
|---|---|---|---|
| aggregation | | | |
| b1 by position (first window / middle / last window / outside arterial monitoring) | 50.0 / 3562.0 / 29.0 / 3.0 | 90.0 / 4311.0 / 41.0 / 13.0 | 214.0 / 3349.0 / 12.0 / 29.0 |
| b2a by position (first window / middle / last window / outside arterial monitoring) | 0.0 / 0.0 / 0.0 / 0.0 | 0.0 / 0.0 / 0.0 / 0.0 | 0.0 / 0.0 / 0.0 / 0.0 |
| b2b by position (first window / middle / last window / outside arterial monitoring) | 58.0 / 26.0 / 0.0 / 3.0 | 88.0 / 30.0 / 0.0 / 2.0 | 186.0 / 16.0 / 0.0 / 0.0 |
| b3 by position (first window / middle / last window / outside arterial monitoring) | 39.0 / 586.0 / 20.0 / 57.0 | 34.0 / 313.0 / 16.0 / 51.0 | 59.0 / 31.0 / 19.3 / 132.7 |
| **C. Cases flagged regardless at full resolution but not after aggregation, >15 minutes** | | | |
| cases | 33 | 65 | 52 |
| restored by b1 alone | 26 | 58 | 48 |
| restored by b2a alone | 0 | 0 | 0 |
| restored by b2b alone | 0 | 3 | 6 |
| restored by b3 alone | 7 | 10 | 2 |
| restored by at least one class alone | 30 | 61 | 48 |
| needing two or more classes | 3 | 4 | 4 |
| largest loss from b1 | 28 | 56 | 49 |
| largest loss from b2a | 0 | 0 | 0 |
| largest loss from b2b | 0 | 0 | 0 |
| largest loss from b3 | 5 | 9 | 3 |
| largest loss from b4 | 0 | 0 | 0 |
| **C. Cases flagged regardless at full resolution but not after aggregation, ≥15 minutes** | | | |
| cases | 29 | 59 | 53 |
| restored by b1 alone | 21 | 50 | 50 |
| restored by b2a alone | 0 | 0 | 0 |
| restored by b2b alone | 0 | 4 | 4 |
| restored by b3 alone | 9 | 10 | 2 |
| restored by at least one class alone | 27 | 54 | 50 |
| needing two or more classes | 2 | 5 | 3 |
| largest loss from b1 | 23 | 52 | 51 |
| largest loss from b2a | 0 | 0 | 0 |
| largest loss from b2b | 0 | 0 | 0 |
| largest loss from b3 | 6 | 7 | 2 |
| largest loss from b4 | 0 | 0 | 0 |
| **D-a: medians, any reading makes a window valid (>15 minutes)** | | | |
| flagged regardless | 155 | 202 | 257 |
| indeterminate | 36 | 62 | 167 |
| not flagged regardless | 129 | 270 | 321 |
| full resolution flagged regardless → indeterminate | 14 | 27 | 37 |

| | Discovery cohort (MOVER, n = 320) | Confirmation cohort (MOVER, n = 534) | VitalDB (n = 745) |
|---|---|---|---|
| full resolution flagged regardless → not flagged regardless | 12 | 27 | 7 |
| full resolution indeterminate → flagged regardless | 0 | 3 | 8 |
| full resolution indeterminate → not flagged regardless | 7 | 8 | 25 |
| full resolution not flagged regardless → flagged regardless | 0 | 5 | 0 |
| full resolution not flagged regardless → indeterminate | 3 | 5 | 33 |
| net difference in flagged proportion, percentage points (95% CI) | -8.1 (-11.2 to -5.3) | -8.6 (-11.4 to -5.8) | -4.8 (-6.8 to -3.1) |
| **D-b: five-minute point sample (>15 minutes)** | | | |
| flagged regardless | 167 | 231 | 291 |
| indeterminate | 64 | 91 | 203 |
| not flagged regardless | 89 | 212 | 251 |
| full resolution flagged regardless → indeterminate | 18 | 22 | 22 |
| full resolution flagged regardless → not flagged regardless | 3 | 6 | 1 |
| full resolution indeterminate → flagged regardless | 1 | 2 | 17 |
| full resolution indeterminate → not flagged regardless | 2 | 5 | 16 |
| full resolution not flagged regardless → flagged regardless | 6 | 9 | 4 |
| full resolution not flagged regardless → indeterminate | 23 | 35 | 84 |
| net difference in flagged proportion, percentage points (95% CI) | -4.4 (-7.8 to -1.2) | -3.2 (-5.6 to -0.8) | -0.3 (-2.0 to 1.3) |
| **Ranges: window starts 1–4 (min–max) and the 15-minute carry-forward pair** | | | |
| flagged regardless → indeterminate: starts 1–4; carry-forward 15 | 23–27; 22 | 41–48; 42 | 43–49; 48 |
| flagged regardless → not flagged regardless: starts 1–4; carry-forward 15 | 7–11; 12 | 20–25; 22 | 2–6; 8 |
| b1 minutes: starts 1–4; carry-forward 15 | 3597.0–3650.0; 3644.0 | 4454.0–4582.0; 4458.0 | 3520.0–3639.0; 3604.0 |
| b2a minutes: starts 1–4; carry-forward 15 | 0.0–0.0; 0.0 | 0.0–0.0; 0.0 | 0.0–0.0; 0.0 |
| b2b minutes: starts 1–4; carry-forward 15 | 61.0–73.0; 128.0 | 112.0–143.0; 164.0 | 188.0–217.0; 224.0 |
| b3 minutes: starts 1–4; carry-forward 15 | 691.0–736.0; 823.0 | 429.0–517.0; 460.0 | 260.0–352.0; 350.8 |

*Post hoc and descriptive (plan, public code repository: protocol/U30_plan.md, tag u30-plan-r1); exposure data only; arterial-line cases. Specification combination (higher of two sources, 5-minute carry-forward), full resolution against five-minute medians at window start 0. Minutes are summed over elementary time intervals, not rounded to whole minutes; per-patient values are mean; median (IQR).*

*The table describes how much hypotension the algorithm records and at which step the classification changes; it does not say which classification is physiologically true. No tests were performed.*

*Denominator of the cause percentages: minutes below 65 mmHg at full resolution that are no longer below 65 mmHg after aggregation, a one-directional loss (discovery cohort 4,433, confirmation cohort 4,989, VitalDB 4,048 minutes); b1 accounted for 82%–89% of it. In the opposite direction, 1,787, 2,143 and 2,238 minutes were not below 65 mmHg at full resolution but were below 65 mmHg after aggregation. The two variants D-a and D-b are alternative rules applied to the same cases, not components of an additive decomposition, and their results should not be added to those of panels A–C.*

**Synthetic examples of aggregation and source order (U30, post hoc; no patient data).** Values counted below 65 mmHg are in bold; — no value (uncovered). Computed with the frozen functions of Module M (specification rules: higher of two sources, 5-minute carry-forward, window start at minute 0); the expected results are checked in the public code repository: `tests/test_U30_examples.R`.

**Example 1a: a brief episode across two five-minute windows.** Window 0–20 minutes; arterial MAP every minute, 50 mmHg at minutes 8–10 and 70 mmHg otherwise.

| Minute | Arterial MAP | Full resolution | Five-minute median | Five-minute point sample |
| --- | --- | --- | --- | --- |
| 0 | 70 | 70 | 70 | 70 |
| 1 | 70 | 70 | 70 | 70 |
| 2 | 70 | 70 | 70 | 70 |
| 3 | 70 | 70 | 70 | 70 |
| 4 | 70 | 70 | 70 | 70 |
| 5 | 70 | 70 | 70 | 70 |
| 6 | 70 | 70 | 70 | 70 |
| 7 | 70 | 70 | 70 | 70 |
| 8 | **50** | **50** | 70 | 70 |
| 9 | **50** | **50** | 70 | 70 |
| 10 | **50** | **50** | 70 | **50** |
| 11 | 70 | 70 | 70 | **50** |

| Minute | Arterial MAP | Full resolution | Five-minute median | Five-minute point sample |
| --- | --- | --- | --- | --- |
| 12 | 70 | 70 | 70 | **50** |
| 13 | 70 | 70 | 70 | **50** |
| 14 | 70 | 70 | 70 | **50** |
| 15 | 70 | 70 | 70 | 70 |
| 16 | 70 | 70 | 70 | 70 |
| 17 | 70 | 70 | 70 | 70 |
| 18 | 70 | 70 | 70 | 70 |
| 19 | 70 | 70 | 70 | 70 |

Minutes below 65 mmHg: full resolution 3; five-minute medians 0 (both windows have a median of 70); five-minute point sample 5 (the window starting at minute 10 takes the value 50 for all 5 minutes).

**Example 1b: an incomplete window.** Window 0–18 minutes; arterial MAP 70 at minutes 0–14 and 50 at minutes 15–17; no cuff readings.

| Minute | Arterial MAP | Full resolution | Five-minute median | Five-minute point sample |
| --- | --- | --- | --- | --- |
| 0 | 70 | 70 | 70 | 70 |
| 1 | 70 | 70 | 70 | 70 |
| 2 | 70 | 70 | 70 | 70 |
| 3 | 70 | 70 | 70 | 70 |
| 4 | 70 | 70 | 70 | 70 |
| 5 | 70 | 70 | 70 | 70 |
| 6 | 70 | 70 | 70 | 70 |
| 7 | 70 | 70 | 70 | 70 |
| 8 | 70 | 70 | 70 | 70 |
| 9 | 70 | 70 | 70 | 70 |
| 10 | 70 | 70 | 70 | 70 |
| 11 | 70 | 70 | 70 | 70 |
| 12 | 70 | 70 | 70 | 70 |
| 13 | 70 | 70 | 70 | 70 |
| 14 | 70 | 70 | 70 | 70 |
| 15 | **50** | **50** | — | **50** |
| 16 | **50** | **50** | — | **50** |
| 17 | **50** | **50** | — | **50** |

Full resolution: 3 minutes below 65, 0 uncovered. Five-minute medians: the last window (minutes 15–18) is observed for 180 seconds, less than the 240 seconds required, so it has no valid median and no cuff value covers it: 0 minutes below 65, 3 uncovered.

**Example 2: the order of the source and gap rules.** Window 0–10 minutes; cuff MAP 80 at minute 0; arterial MAP 55 at minutes 2 and 3.

| Minute | Arterial MAP | Cuff MAP | Sources combined, then carried forward | Each source carried forward, then the higher value |
|---|---|---|---|---|
| 0 | — | 80 | 80 | 80 |
| 1 | — | — | 80 | 80 |
| 2 | **55** | — | **55** | 80 |
| 3 | **55** | — | **55** | 80 |
| 4 | — | — | **55** | 80 |
| 5 | — | — | **55** | **55** |
| 6 | — | — | **55** | **55** |
| 7 | — | — | **55** | **55** |
| 8 | — | — | — | — |
| 9 | — | — | — | — |

Sources combined first, then carried forward: 6 minutes below 65 (the arterial value 55 is carried to minute 8), 2 uncovered. Each source carried forward first, then the higher value: 3 minutes below 65 (the cuff value 80, carried to minute 5, masks the arterial 55 at minutes 2–4), 2 uncovered.

#### S11.4 Compatibility with the 2020 public version of BP-03 (post hoc)

*Note.* Five-minute-median values in this section were updated after the correction described in Supplement S2 (tag u42-d3fix-r1).

Source: reference 21 of the main text, the most recent public specification of BP-03 that needs no sign-in (Multicenter Perioperative Outcomes Group, Standardized Data File, Appendix 2: measure specifications, version 2020, updated 5 October 2021; BP-03 last updated 20 September 2021). It was downloaded without sign-in on 24 October 2026; SHA-256 `6f1c6243d7eb7c84e8a26e73378d03d22720076699b592e8c3b3d023336c1b61`. The baseline exclusion and the artifact rule used below were checked word for word against the downloaded text. The current specification moved artifact handling and the baseline to phenotypes that require sign-in, so this section checks robustness to the public version and does not represent MPOG's current measure.

Post hoc and descriptive, using exposure data only (plan, public code repository: protocol/U33_plan.md, committed before running; tags u33-plan-r1 and u33-r1; two independent runs byte-identical). Original registered outputs are archived; median-branch values shown here incorporate correction u42-d3fix-r1.

#### Table S11.4a. Rules of the 2020 public version compared with the approximation of protocol version 3.0.

| Element | Public version | Approximation in protocol v3.0 | Assessment |
| --- | --- | --- | --- |
| Age <18 years | Excluded | All three cohorts are adults (count 0 in U31F; Supplementary File 2, A8.1) | Consistent (by cohort definition) |
| ASA 5–6 | Excluded | Not excluded; count 0 in U31F (Supplementary File 2, A8.1) | Same result (no such case in the three cohorts) |
| Baseline MAP | Highest preoperative MAP <65 excluded | Sensitivity analysis: first valid MAP <65 in the specification window excluded | **Not consistent** (recomputed under the public version as G1 of U33) |
| CPT 01996, 01958, labour epidurals | Excluded | The cohorts include only surgical anesthesia cases | Consistent (by cohort definition) |
| Organ harvest, cardiac surgery, heart, liver and lung transplants, 01999 | Excluded | The cohorts are gastrointestinal and other non-cardiac operations; count 0 by name rules in U31F (Supplementary File 2, A8.1) | Consistent (by cohort definition; neither MOVER nor VitalDB has a CPT field) |
| Invalid times | Excluded | Cases with an undefined specification window are left out of the specification-side comparisons and counted separately | Broadly consistent |
| Artifacts | Systolic and diastolic at least 5 apart; MAP ≥10; no upper limit | MAP 20–200 mmHg, artifact rules of R0; systolic > diastolic required when MAP is computed from them | **Not consistent** (specification side recomputed under the public version as G2 of U33) |
| Higher of two methods | Yes | Yes (specification combination) | Consistent |
| Carry-forward | Up to 5 minutes | 5 minutes on the specification side | Consistent |
| Window start | First reading after the latest of anesthesia start, patient in room and data-capture start | First reading at or after the later of anesthesia start and patient in room (MOVER has no data-capture start; VitalDB uses the recording start in place of patient in room) | Approximate (stated in the protocol) |
| Window end | Patient out of room, else data-capture end, else anesthesia end | Patient out of room, else anesthesia end | Approximate (stated in the protocol) |
| Attribution | "Responsible Provider: All providers for a given case whose individual cumulative MAP < 65mmHG exceeds the 15-minute timeframe." (document page 14) | Minutes counted per case (this study) | Different unit: case-level results, not per-clinician attribution |

#### Robustness check against the most recent public BP-03 rules (U33, post hoc; exposure data only).

##### Table A. Cases excluded and readings affected, by cohort (all cases; arterial-line cases)

| | Discovery cohort (MOVER) | Confirmation cohort (MOVER) | VitalDB |
|---|---|---|---|
| Cases | 730; 320 | 1,690; 534 | 1,363; 745 |
| G1: preoperative (PRE-OP) baseline available | 702; 307 | 1,605; 507 | not applicable |
| G1: no preoperative baseline (not excluded) | 28; 13 | 85; 27 | not applicable |
| G1: highest preoperative MAP <65, excluded | 0; 0 | 1; 0 | 0; 0 |
| G2: readings removed because systolic and diastolic differ by <5 mmHg (same case, source and time) | 3,149; 2,561 | 5,466; 4,518 | — |
| G2: same readings, within the specification-window limits | 2,302; 2,177 | 4,462; 3,945 | — |
| G2: reading rows removed additionally (kept by the registered rule) | 1,822; 1,347 | 2,356; 2,145 | — |
| G2: same rows, within the specification-window limits | 891; 890 | 1,638; 1,638 | — |
| G2: reading rows kept additionally, MAP 10–19 (removed by the registered rule) | 171; 149 | 215; 205 | — |
| G2: reading rows kept additionally, MAP >200 | 1,172; 1,054 | 1,793; 1,660 | — |
| G2: reading rows kept additionally, within the specification-window limits | 1,070; 1,068 | 1,673; 1,656 | — |
| G2: raw values kept additionally, 10–19 (no paired systolic and diastolic values; the 5-mmHg rule does not apply) | — | — | 8,637; 8,634 |
| G2: raw values kept additionally, >200 | — | — | 43,976; 43,529 |
| G2: per-minute rows only in the registered readings | — | — | 4,088; 4,081 |
| G2: per-minute rows only in the G2 readings | — | — | 4,807; 4,783 |
| G2: cases whose readings changed | 321; 286 | 490; 447 | 740; 732 |

##### Table B (Discovery cohort (MOVER)). Module M items 1, 2 and 4: registered result and each variant (change from registered in brackets)

| | Registered (v3-real-r1) | G1 | G2 | G3 |
|---|---|---|---|---|
| Cases analyzed: all; arterial line | 730; 320 | 730; 320 (nothing changed; registered | 730; 320 | 730; 320 (same as G2) |

| | Registered (v3-real-r1) | G1 | G2 | G3 |
| --- | --- | --- | --- | --- |
| | | result) | | |
| Item 1, engine >15 vs specification >15, all cases: net difference in flagged proportion, percentage points (95% CI) | -0.8 (-1.9 to 0.3) | -0.8 (-1.9 to 0.3) [0.0] | -2.2 (-3.6 to -0.7) [-1.4] | -2.2 (-3.6 to -0.7) [-1.4] |
| kappa | 0.947 | 0.947 [0.000] | 0.911 [-0.036] | 0.911 [-0.036] |
| Item 1, same, arterial-line cases: net difference in flagged proportion, percentage points (95% CI) | -0.3 (-2.5 to 1.9) | -0.3 (-2.5 to 1.9) [0.0] | -3.4 (-6.6 to -0.6) [-3.1] | -3.4 (-6.6 to -0.6) [-3.1] |
| kappa | 0.917 | 0.917 [0.000] | 0.842 [-0.075] | 0.842 [-0.075] |
| Item 1, same, other cases: net difference in flagged proportion, percentage points (95% CI) | -1.2 (-2.4 to -0.2) | -1.2 (-2.4 to -0.2) [0.0] | -1.2 (-2.4 to -0.2) [0.0] | -1.2 (-2.4 to -0.2) [0.0] |
| kappa | 0.963 | 0.963 [0.000] | 0.963 [0.000] | 0.963 [0.000] |
| Item 1, ≥15 minutes (sensitivity), all cases: net difference in flagged proportion, percentage points (95% CI) | -1.0 (-2.1 to 0.1) | -1.0 (-2.1 to 0.1) [0.0] | -2.1 (-3.4 to -0.7) [-1.1] | -2.1 (-3.4 to -0.7) [-1.1] |
| kappa | 0.951 | 0.951 [0.000] | 0.921 [-0.029] | 0.921 [-0.029] |
| Item 1, sources carried forward separately, all cases: net difference in flagged proportion, percentage points (95% CI) | -2.9 (-4.4 to -1.4) | -2.9 (-4.4 to -1.4) [0.0] | -3.6 (-5.2 to -1.9) [-0.7] | -3.6 (-5.2 to -1.9) [-0.7] |
| kappa | 0.902 | 0.902 [0.000] | 0.886 [-0.015] | 0.886 [-0.015] |
| Item 1, excluding first valid MAP <65 (registered approximation), all cases: net difference in flagged proportion, percentage points (95% CI) | -0.6 (-1.7 to 0.4) | -0.6 (-1.7 to 0.4) [0.0] | -2.4 (-3.9 to -1.0) [-1.8] | -2.4 (-3.9 to -1.0) [-1.8] |
| kappa | 0.956 | 0.956 [0.000] | 0.917 [-0.039] | 0.917 [-0.039] |
| Item 2, full resolution vs five-minute medians (start 0), arterial line: net difference, percentage points (95% CI) | -10.3 (-13.8 to -6.9) | -10.3 (-13.8 to -6.9) [0.0] | -9.1 (-12.2 to -5.9) [+1.2] | -9.1 (-12.2 to -5.9) [+1.2] |
| kappa | 0.796 | 0.796 [0.000] | 0.808 [+0.012] | 0.808 [+0.012] |
| Item 2, full resolution vs five-minute medians (start 1), arterial line: net difference, percentage points (95% CI) | -10.6 (-14.1 to -7.5) | -10.6 (-14.1 to -7.5) [0.0] | -9.4 (-12.5 to -6.2) [+1.2] | -9.4 (-12.5 to -6.2) [+1.2] |
| kappa | 0.790 | 0.790 [0.000] | 0.802 [+0.012] | 0.802 [+0.012] |
| Item 2, full resolution vs five-minute medians (start 2), arterial line: net difference, percentage points (95% CI) | -10.3 (-13.8 to -7.2) | -10.3 (-13.8 to -7.2) [0.0] | -9.7 (-13.1 to -6.6) [+0.6] | -9.7 (-13.1 to -6.6) [+0.6] |
| kappa | 0.796 | 0.796 [0.000] | 0.808 [+0.012] | 0.808 [+0.012] |
| Item 2, full resolution vs five-minute medians (start 3), arterial line: net difference, percentage points (95% CI) | -10.6 (-14.1 to -7.2) | -10.6 (-14.1 to -7.2) [0.0] | -10.0 (-13.4 to -6.9) [+0.6] | -10.0 (-13.4 to -6.9) [+0.6] |

| | Registered (v3-real-r1) | G1 | G2 | G3 |
| --- | --- | --- | --- | --- |
| kappa | 0.790 | 0.790 [0.000] | 0.802 [+0.012] | 0.802 [+0.012] |
| Item 2, full resolution vs five-minute medians (start 4), arterial line: net difference, percentage points (95% CI) | -10.6 (-14.1 to -7.2) | -10.6 (-14.1 to -7.2) [0.0] | -10.3 (-13.8 to -7.2) [+0.3] | -10.3 (-13.8 to -7.2) [+0.3] |
| kappa | 0.790 | 0.790 [0.000] | 0.796 [+0.006] | 0.796 [+0.006] |
| Item 4, engine combination, >15, all cases: flagged regardless / indeterminate / not flagged regardless | 271 / 213 / 246 | 271 / 213 / 246 | 271 / 213 / 246 | 271 / 213 / 246 |
| indeterminate proportion, % | 29.2 | 29.2 [0.0] | 29.2 [0.0] | 29.2 [0.0] |
| Item 4, specification combination, >15, all cases: flagged regardless / indeterminate / not flagged regardless | 265 / 134 / 331 | 265 / 134 / 331 | 255 / 139 / 336 | 255 / 139 / 336 |
| indeterminate proportion, % | 18.4 | 18.4 [0.0] | 19.0 [+0.7] | 19.0 [+0.7] |
| Item 4, specification combination, ≥15, all cases: flagged regardless / indeterminate / not flagged regardless | 277 / 140 / 313 | 277 / 140 / 313 | 269 / 141 / 320 | 269 / 141 / 320 |
| indeterminate proportion, % | 19.2 | 19.2 [0.0] | 19.3 [+0.1] | 19.3 [+0.1] |
| Item 4, specification combination, >15, arterial line: flagged regardless / indeterminate / not flagged regardless | 181 / 26 / 113 | 181 / 26 / 113 | 171 / 31 / 118 | 171 / 31 / 118 |
| indeterminate proportion, % | 8.1 | 8.1 [0.0] | 9.7 [+1.6] | 9.7 [+1.6] |
| Item 4, specification combination with five-minute medians (start 0), >15, arterial line: flagged regardless / indeterminate / not flagged regardless | 148 / 52 / 120 | 148 / 52 / 120 | 142 / 53 / 125 | 142 / 53 / 125 |
| indeterminate proportion, % | 16.2 | 16.2 [0.0] | 16.6 [+0.3] | 16.6 [+0.3] |

#### Table B (Confirmation cohort (MOVER)). Module M items 1, 2 and 4: registered result and each variant (change from registered in brackets)

| | Registered (v3-real-r1) | G1 | G2 | G3 |
| --- | --- | --- | --- | --- |
| Cases analyzed: all; arterial line | 1,690; 534 | 1,689; 534 | 1,690; 534 | 1,689; 534 |
| Item 1, engine >15 vs specification >15, all cases: net difference in flagged proportion, percentage points (95% CI) | -1.7 (-2.4 to -0.9) | -1.7 (-2.4 to -0.9) [0.0] | -2.3 (-3.3 to -1.5) [-0.7] | -2.3 (-3.3 to -1.5) [-0.7] |
| kappa | 0.935 | 0.935 [0.000] | 0.916 [-0.019] | 0.916 [-0.019] |
| Item 1, same, arterial-line cases: net difference in flagged proportion, percentage points (95% CI) | -1.1 (-3.0 to 0.6) | -1.1 (-3.0 to 0.6) [0.0] | -3.2 (-5.4 to -1.1) [-2.1] | -3.2 (-5.4 to -1.1) [-2.1] |
| kappa | 0.910 | 0.910 [0.000] | 0.861 [-0.049] | 0.861 [-0.049] |
| Item 1, same, other cases: net difference in flagged proportion, percentage points (95% CI) | -1.9 (-2.7 to -1.1) | -1.9 (-2.8 to -1.2) [0.0] | -1.9 (-2.7 to -1.1) [0.0] | -1.9 (-2.8 to -1.2) [0.0] |
| kappa | 0.944 | 0.944 | 0.944 | 0.944 |

| | Registered (v3-real-r1) | G1 | G2 | G3 |
|---|---|---|---|---|
| | | [0.000] | [0.000] | [0.000] |
| Item 1, ≥15 minutes (sensitivity), all cases: net difference in flagged proportion, percentage points (95% CI) | -1.5 (-2.2 to -0.8) | -1.5 (-2.2 to -0.7) [0.0] | -2.2 (-3.1 to -1.4) [-0.7] | -2.2 (-3.1 to -1.4) [-0.7] |
| kappa | 0.941 | 0.941 [0.000] | 0.922 [-0.020] | 0.922 [-0.020] |
| Item 1, sources carried forward separately, all cases: net difference in flagged proportion, percentage points (95% CI) | -4.3 (-5.4 to -3.3) | -4.3 (-5.4 to -3.3) [0.0] | -4.9 (-6.0 to -3.8) [-0.5] | -4.9 (-6.0 to -3.8) [-0.5] |
| kappa | 0.879 | 0.879 [0.000] | 0.869 [-0.011] | 0.869 [-0.011] |
| Item 1, excluding first valid MAP <65 (registered approximation), all cases: net difference in flagged proportion, percentage points (95% CI) | -1.3 (-2.1 to -0.6) | -1.3 (-2.1 to -0.6) [0.0] | -2.2 (-3.1 to -1.4) [-0.9] | -2.2 (-3.1 to -1.4) [-0.9] |
| kappa | 0.940 | 0.940 [0.000] | 0.921 [-0.019] | 0.921 [-0.019] |
| Item 2, full resolution vs five-minute medians (start 0), arterial line: net difference, percentage points (95% CI) | -11.6 (-14.6 to -9.0) | -11.6 (-14.6 to -9.0) [0.0] | -11.2 (-14.2 to -8.6) [+0.4] | -11.2 (-14.2 to -8.6) [+0.4] |
| kappa | 0.740 | 0.740 [0.000] | 0.735 [-0.004] | 0.735 [-0.004] |
| Item 2, full resolution vs five-minute medians (start 1), arterial line: net difference, percentage points (95% CI) | -10.9 (-13.7 to -7.9) | -10.9 (-13.7 to -7.9) [0.0] | -10.9 (-13.7 to -8.1) [0.0] | -10.9 (-13.7 to -8.1) [0.0] |
| kappa | 0.740 | 0.740 [0.000] | 0.743 [+0.003] | 0.743 [+0.003] |
| Item 2, full resolution vs five-minute medians (start 2), arterial line: net difference, percentage points (95% CI) | -12.2 (-15.2 to -9.4) | -12.2 (-15.2 to -9.4) [0.0] | -11.4 (-14.4 to -8.8) [+0.7] | -11.4 (-14.4 to -8.8) [+0.7] |
| kappa | 0.736 | 0.736 [0.000] | 0.747 [+0.011] | 0.747 [+0.011] |
| Item 2, full resolution vs five-minute medians (start 3), arterial line: net difference, percentage points (95% CI) | -12.0 (-14.8 to -9.2) | -12.0 (-14.8 to -9.2) [0.0] | -11.4 (-14.0 to -8.8) [+0.6] | -11.4 (-14.0 to -8.8) [+0.6] |
| kappa | 0.747 | 0.747 [0.000] | 0.755 [+0.007] | 0.755 [+0.007] |
| Item 2, full resolution vs five-minute medians (start 4), arterial line: net difference, percentage points (95% CI) | -12.4 (-15.4 to -9.6) | -12.4 (-15.4 to -9.6) [0.0] | -12.2 (-15.2 to -9.4) [+0.2] | -12.2 (-15.2 to -9.4) [+0.2] |
| kappa | 0.732 | 0.732 [0.000] | 0.731 [-0.001] | 0.731 [-0.001] |
| Item 4, engine combination, >15, all cases: flagged regardless / indeterminate / not flagged regardless | 516 / 502 / 672 | 516 / 501 / 672 | 516 / 502 / 672 | 516 / 501 / 672 |
| indeterminate proportion, % | 29.7 | 29.7 [0.0] | 29.7 [0.0] | 29.7 [0.0] |
| Item 4, specification combination, >15, all cases: flagged regardless / indeterminate / not flagged regardless | 488 / 322 / 880 | 488 / 322 / 879 | 477 / 321 / 892 | 477 / 321 / 891 |
| indeterminate proportion, % | 19.1 | 19.1 [0.0] | 19.0 [-0.1] | 19.0 [0.0] |

| | Registered (v3-real-r1) | G1 | G2 | G3 |
| --- | --- | --- | --- | --- |
| Item 4, specification combination, ≥15, all cases: flagged regardless / indeterminate / not flagged regardless | 525 / 330 / 835 | 525 / 330 / 834 | 513 / 322 / 855 | 513 / 322 / 854 |
| indeterminate proportion, % | 19.5 | 19.5 [0.0] | 19.1 [-0.5] | 19.1 [-0.5] |
| Item 4, specification combination, >15, arterial line: flagged regardless / indeterminate / not flagged regardless | 248 / 41 / 245 | 248 / 41 / 245 | 237 / 40 / 257 | 237 / 40 / 257 |
| indeterminate proportion, % | 7.7 | 7.7 [0.0] | 7.5 [-0.2] | 7.5 [-0.2] |
| Item 4, specification combination with five-minute medians (start 0), >15, arterial line: flagged regardless / indeterminate / not flagged regardless | 186 / 103 / 245 | 186 / 103 / 245 | 177 / 95 / 262 | 177 / 95 / 262 |
| indeterminate proportion, % | 19.3 | 19.3 [0.0] | 17.8 [-1.5] | 17.8 [-1.5] |

#### Table B (VitalDB). Module M items 1, 2 and 4: registered result and each variant (change from registered in brackets)

| | Registered (v3-real-r1) | G1 | G2 | G3 |
| --- | --- | --- | --- | --- |
| Cases analyzed: all; arterial line | 1,363; 745 | 1,363; 745 (nothing changed; registered result) | 1,363; 745 | 1,363; 745 (same as G2) |
| Item 1, engine >15 vs specification >15, all cases: net difference in flagged proportion, percentage points (95% CI) | -1.1 (-1.9 to -0.3) | -1.1 (-1.9 to -0.3) [0.0] | -0.6 (-1.4 to 0.2) [+0.5] | -0.6 (-1.4 to 0.2) [+0.5] |
| kappa | 0.950 | 0.950 [0.000] | 0.946 [-0.005] | 0.946 [-0.005] |
| Item 1, same, arterial-line cases: net difference in flagged proportion, percentage points (95% CI) | -1.3 (-2.7 to 0.0) | -1.3 (-2.7 to 0.0) [0.0] | -0.4 (-1.9 to 1.1) [+0.9] | -0.4 (-1.9 to 1.1) [+0.9] |
| kappa | 0.927 | 0.927 [0.000] | 0.919 [-0.008] | 0.919 [-0.008] |
| Item 1, same, other cases: net difference in flagged proportion, percentage points (95% CI) | -0.8 (-1.6 to -0.2) | -0.8 (-1.6 to -0.2) [0.0] | -0.8 (-1.6 to -0.2) [0.0] | -0.8 (-1.6 to -0.2) [0.0] |
| kappa | 0.981 | 0.981 [0.000] | 0.981 [0.000] | 0.981 [0.000] |
| Item 1, ≥15 minutes (sensitivity), all cases: net difference in flagged proportion, percentage points (95% CI) | -0.1 (-0.8 to 0.5) | -0.1 (-0.8 to 0.5) [0.0] | 0.1 (-0.7 to 0.9) [+0.3] | 0.1 (-0.7 to 0.9) [+0.3] |
| kappa | 0.962 | 0.962 [0.000] | 0.953 [-0.009] | 0.953 [-0.009] |
| Item 1, sources carried forward separately, all cases: net difference in flagged proportion, percentage points (95% CI) | -2.9 (-4.0 to -1.9) | -2.9 (-4.0 to -1.9) [0.0] | -3.0 (-4.1 to -2.0) [-0.1] | -3.0 (-4.1 to -2.0) [-0.1] |
| kappa | 0.917 | 0.917 [0.000] | 0.911 [-0.007] | 0.911 [-0.007] |
| Item 1, excluding first valid MAP <65 | -1.1 (-1.9 to | -1.1 (-1.9 to -0.2) | -0.8 (-1.6 | -0.8 (-1.6 |

| | Registered (v3-real-r1) | G1 | G2 | G3 |
|---|---|---|---|---|
| (registered approximation), all cases: net difference in flagged proportion, percentage points (95% CI) | -0.2) | [0.0] | to 0.0) [+0.3] | to 0.0) [+0.3] |
| kappa | 0.949 | 0.949 [0.000] | 0.948 [0.000] | 0.948 [0.000] |
| Item 2, full resolution vs five-minute medians (start 0), arterial line: net difference, percentage points (95% CI) | -6.3 (-8.2 to -4.4) | -6.3 (-8.2 to -4.4) [0.0] | -6.8 (-8.9 to -5.0) [-0.5] | -6.8 (-8.9 to -5.0) [-0.5] |
| kappa | 0.835 | 0.835 [0.000] | 0.825 [-0.010] | 0.825 [-0.010] |
| Item 2, full resolution vs five-minute medians (start 1), arterial line: net difference, percentage points (95% CI) | -6.6 (-8.6 to -4.8) | -6.6 (-8.6 to -4.8) [0.0] | -7.2 (-9.4 to -5.4) [-0.7] | -7.2 (-9.4 to -5.4) [-0.7] |
| kappa | 0.835 | 0.835 [0.000] | 0.816 [-0.019] | 0.816 [-0.019] |
| Item 2, full resolution vs five-minute medians (start 2), arterial line: net difference, percentage points (95% CI) | -6.7 (-8.9 to -4.8) | -6.7 (-8.9 to -4.8) [0.0] | -8.1 (-10.2 to -6.0) [-1.3] | -8.1 (-10.2 to -6.0) [-1.3] |
| kappa | 0.826 | 0.826 [0.000] | 0.804 [-0.022] | 0.804 [-0.022] |
| Item 2, full resolution vs five-minute medians (start 3), arterial line: net difference, percentage points (95% CI) | -5.9 (-7.8 to -4.0) | -5.9 (-7.8 to -4.0) [0.0] | -6.6 (-8.6 to -4.6) [-0.7] | -6.6 (-8.6 to -4.6) [-0.7] |
| kappa | 0.844 | 0.844 [0.000] | 0.831 [-0.013] | 0.831 [-0.013] |
| Item 2, full resolution vs five-minute medians (start 4), arterial line: net difference, percentage points (95% CI) | -5.5 (-7.4 to -3.6) | -5.5 (-7.4 to -3.6) [0.0] | -6.0 (-7.9 to -4.2) [-0.5] | -6.0 (-7.9 to -4.2) [-0.5] |
| kappa | 0.853 | 0.853 [0.000] | 0.843 [-0.010] | 0.843 [-0.010] |
| Item 4, engine combination, >15, all cases: flagged regardless / indeterminate / not flagged regardless | 490 / 679 / 194 | 490 / 679 / 194 | 490 / 679 / 194 | 490 / 679 / 194 |
| indeterminate proportion, % | 49.8 | 49.8 [0.0] | 49.8 [0.0] | 49.8 [0.0] |
| Item 4, specification combination, >15, all cases: flagged regardless / indeterminate / not flagged regardless | 475 / 302 / 586 | 475 / 302 / 586 | 482 / 295 / 586 | 482 / 295 / 586 |
| indeterminate proportion, % | 22.2 | 22.2 [0.0] | 21.6 [-0.5] | 21.6 [-0.5] |
| Item 4, specification combination, ≥15, all cases: flagged regardless / indeterminate / not flagged regardless | 509 / 270 / 584 | 509 / 270 / 584 | 513 / 266 / 584 | 513 / 266 / 584 |
| indeterminate proportion, % | 19.8 | 19.8 [0.0] | 19.5 [-0.3] | 19.5 [-0.3] |
| Item 4, specification combination, >15, arterial line: flagged regardless / indeterminate / not flagged regardless | 293 / 130 / 322 | 293 / 130 / 322 | 300 / 123 / 322 | 300 / 123 / 322 |
| indeterminate proportion, % | 17.4 | 17.4 [0.0] | 16.5 [-0.9] | 16.5 [-0.9] |
| Item 4, specification combination with five-minute medians (start 0), >15, arterial line: flagged regardless / indeterminate / not flagged regardless | 246 / 228 / 271 | 246 / 228 / 271 | 249 / 224 / 272 | 249 / 224 / 272 |

| | Registered (v3-real-r1) | G1 | G2 | G3 |
| --- | --- | --- | --- | --- |
| indeterminate proportion, % | 30.6 | 30.6 [0.0] | 30.1 [-0.5] | 30.1 [-0.5] |

*Post hoc robustness check (plan, public code repository: protocol/U33_plan.md, tag u33-plan-r1); exposure data only. Rules from the most recent public BP-03 specification: MPOG Standardized Data File – Appendix 2, Measure Specifications, Version 2020 (updated 5 October 2021; BP-03 last updated 20 September 2021), downloaded without sign-in (public code repository: protocol/external/SOURCES.md). The current specification moved artifact handling and the baseline to phenotypes that require sign-in and could not be checked. Original registered outputs are archived; median-branch values shown here incorporate correction u42-d3fix-r1.*

*G1 excludes cases whose highest preoperative MAP (PRE-OP flowsheet records within 24 hours before room entry, 20–200 mmHg) is <65 mmHg; cases without preoperative records are kept (no fallback specified). G1 does not apply to VitalDB, which lacks a preoperative blood-pressure field. G2 applies the public artifact rule to the specification side only: a reading (same case, source and time) is removed when systolic and diastolic values differ by <5 mmHg, and MAP values <10 are removed with no upper limit (registered rule: 20–200 mmHg). In VitalDB, only the MAP <10 criterion applies because only mean pressures were downloaded. The engine side keeps the registered readings. G3 combines G1 and G2.*

*Each variant recomputes module M with the frozen functions; per-case results of cases not affected by a variant were identical to the registered ones. Differences (variant minus registered) are descriptive; no tests were performed.*

#### S11.5 Distance from the 15-minute limit in indeterminate cases, and intervals between readings (post hoc)

*Note.* Five-minute-median values in this section were updated after the correction described in Supplement S2 (tag u42-d3fix-r1).

Post hoc and descriptive, using exposure data only (plan, public code repository: protocol/U34_plan.md, committed before running; tags u34-plan-r1 and u34-r1; two independent runs byte-identical). Original registered outputs are archived; median-branch values shown here incorporate correction u42-d3fix-r1.

#### Minutes needed to change the classification of indeterminate cases; monitoring gaps and BP-02 (U34, post hoc; exposure data only).

**Table A. Indeterminate cases: minutes of hypotension in the uncovered time needed to reach the 15-minute limit**

| | Discovery cohort (MOVER) | Confirmation cohort (MOVER) | VitalDB |
| --- | --- | --- | --- |
| ***Specification combination, full resolution, >15 minutes (main analysis): all cases*** | | | |
| Cases; indeterminate, n (% of cases) | 730; 134 (18.4%) | 1,690; 322 (19.1%) | 1,363; 302 (22.2%) |
| Distance from the 15-minute limit, $D = 15 - H$: median (IQR) | 9.5 (4.0–13.0) | 7.0 (3.0–13.8) | 4.0 (2.0–7.0) |
| D: minimum–maximum | 0.0–15.0 | 0.0–15.0 | 0.0–15.0 |
| D ≤ 1 minute, n (%) | 20 (14.9%) | 52 (16.1%) | 63 (20.9%) |
| D ≤ 5 minutes, n (%) | 46 (34.3%) | 127 (39.4%) | 190 (62.9%) |
| D ≤ 10 minutes, n (%) | 85 (63.4%) | 210 (65.2%) | 257 (85.1%) |
| Uncovered minutes, U: median (IQR) | 18.0 (11.0–28.8) | 17.0 (9.0–32.8) | 8.0 (5.8–12.6) |
| Share of the uncovered time below 65 needed to reach the 15-minute limit, D/U: median (IQR) | 0.46 (0.17–0.70) | 0.33 (0.12–0.66) | 0.56 (0.25–0.78) |
| ***Specification combination, full resolution, >15 minutes: arterial-line cases*** | | | |
| Cases; indeterminate, n (% of cases) | 320; 26 (8.1%) | 534; 41 (7.7%) | 745; 130 (17.4%) |
| Distance from the 15-minute limit, $D = 15 - H$: median (IQR) | 5.0 (2.0–10.0) | 5.0 (1.0–9.0) | 3.0 (1.0–5.0) |
| D: minimum–maximum | 0.0–14.0 | 0.0–15.0 | 0.0–15.0 |
| D ≤ 1 minute, n (%) | 6 (23.1%) | 11 (26.8%) | 38 (29.2%) |
| D ≤ 5 minutes, n (%) | 14 (53.8%) | 21 (51.2%) | 103 (79.2%) |
| D ≤ 10 minutes, n (%) | 20 (76.9%) | 34 (82.9%) | 120 (92.3%) |
| Uncovered minutes, U: median (IQR) | 9.5 (6.2–16.0) | 10.0 (5.0–24.0) | 5.7 (5.1–7.6) |
| Share of the uncovered time below 65 needed to reach the 15-minute limit, D/U: median (IQR) | 0.60 (0.28–0.69) | 0.33 (0.16–0.50) | 0.54 (0.18–0.78) |
| ***Specification combination, full resolution, >15 minutes: other cases*** | | | |
| Cases; indeterminate, n (% of cases) | 410; 108 (26.3%) | 1,156; 281 (24.3%) | 618; 172 (27.8%) |

| | Discovery cohort (MOVER) | Confirmation cohort (MOVER) | VitalDB |
|---|---|---|---|
| Distance from the 15-minute limit, D = 15 − H: median (IQR) | 10.0 (4.8–15.0) | 8.0 (3.0–15.0) | 5.0 (3.0–10.0) |
| D: minimum–maximum | 0.0–15.0 | 0.0–15.0 | 0.0–15.0 |
| D ≤ 1 minute, n (%) | 14 (13.0%) | 41 (14.6%) | 25 (14.5%) |
| D ≤ 5 minutes, n (%) | 32 (29.6%) | 106 (37.7%) | 87 (50.6%) |
| D ≤ 10 minutes, n (%) | 65 (60.2%) | 176 (62.6%) | 137 (79.7%) |
| Uncovered minutes, U: median (IQR) | 19.5 (12.0–33.2) | 17.0 (10.0–33.0) | 10.2 (7.4–14.2) |
| Share of the uncovered time below 65 needed to reach the 15-minute limit, D/U: median (IQR) | 0.42 (0.13–0.70) | 0.38 (0.11–0.68) | 0.56 (0.28–0.81) |
| ***Engine combination, >15 minutes: all cases*** | | | |
| Cases; indeterminate, n (% of cases) | 730; 213 (29.2%) | 1,690; 502 (29.7%) | 1,363; 679 (49.8%) |
| Distance from the 15-minute limit, D = 15 − H: median (IQR) | 8.0 (4.0–12.0) | 7.0 (3.0–13.0) | 9.0 (5.0–13.0) |
| D: minimum–maximum | 0.0–15.0 | 0.0–15.0 | 0.0–15.0 |
| D ≤ 1 minute, n (%) | 24 (11.3%) | 59 (11.8%) | 54 (8.0%) |
| D ≤ 5 minutes, n (%) | 78 (36.6%) | 202 (40.2%) | 195 (28.7%) |
| D ≤ 10 minutes, n (%) | 140 (65.7%) | 317 (63.1%) | 400 (58.9%) |
| Uncovered minutes, U: median (IQR) | 25.0 (13.0–35.0) | 21.0 (9.0–33.0) | 23.6 (17.0–32.8) |
| Share of the uncovered time below 65 needed to reach the 15-minute limit, D/U: median (IQR) | 0.37 (0.17–0.56) | 0.38 (0.17–0.60) | 0.37 (0.20–0.56) |
| ***Specification combination with five-minute medians (start 0), >15 minutes: arterial-line cases*** | | | |
| Cases; indeterminate, n (% of cases) | 320; 52 (16.2%) | 534; 103 (19.3%) | 745; 228 (30.6%) |
| Distance from the 15-minute limit, D = 15 − H: median (IQR) | 5.0 (4.0–11.2) | 5.0 (1.0–10.0) | 5.0 (3.0–10.0) |
| D: minimum–maximum | 0.0–15.0 | 0.0–15.0 | 0.0–15.0 |
| D ≤ 1 minute, n (%) | 8 (15.4%) | 27 (26.2%) | 49 (21.5%) |
| D ≤ 5 minutes, n (%) | 28 (53.8%) | 63 (61.2%) | 130 (57.0%) |
| D ≤ 10 minutes, n (%) | 38 (73.1%) | 80 (77.7%) | 205 (89.9%) |
| Uncovered minutes, U: median (IQR) | 16.5 (9.0–54.2) | 10.0 (7.0–23.5) | 10.5 (8.8–12.0) |
| Share of the uncovered time below 65 needed to reach the 15-minute limit, D/U: median (IQR) | 0.35 (0.04–0.63) | 0.36 (0.09–0.60) | 0.55 (0.31–0.79) |
| ***Source of the uncovered time*** | | | |
| Specification combination, full resolution | All uncovered time is time beyond the 5-minute carry-forward limit with no reading (by construction) | All uncovered time is time beyond the 5-minute carry-forward limit with no reading (by construction) | All uncovered time is time beyond the 5-minute carry-forward limit with no reading (by construction) |

| | Discovery cohort (MOVER) | Confirmation cohort (MOVER) | VitalDB |
|---|---|---|---|
| Engine combination, arterial-line cases: time that the discarded cuff readings could have covered | Not distinguishable from the existing files | Not distinguishable from the existing files | Not distinguishable from the existing files |
| Five-minute medians: minutes below 65 that became uncovered because the window was invalid and no cuff value was available (U30, b3; arterial-line cases, n = 320 / 534 / 745), minutes (% of all minutes below 65 lost on aggregation) | 702.0 (15.8%) | 414.0 (8.3%) | 242.0 (6.0%) |

#### Table B. Indeterminate classification, monitoring gaps and BP-02 (specification combination, full resolution, >15 minutes)

| | Discovery cohort (MOVER) | Confirmation cohort (MOVER) | VitalDB |
|---|---|---|---|
| Per-case check: uncovered minutes recomputed from the readings equal the registered values, n / N | 730 / 730 | 1,690 / 1,690 | 1,363 / 1,363 |
| ***B1. BP-03 status × BP-02 gap (>10 minutes between consecutive readings): all cases*** | | | |
| Flagged regardless: cases; with a >10-minute gap, n (%); without | 265; 33 (12.5%); 232 | 488; 68 (13.9%); 420 | 475; 28 (5.9%); 447 |
| Indeterminate: cases; with a >10-minute gap, n (%); without | 134; 57 (42.5%); 77 | 322; 137 (42.5%); 185 | 302; 46 (15.2%); 256 |
| Not flagged regardless: cases; with a >10-minute gap, n (%); without | 331; 4 (1.2%); 327 | 880; 25 (2.8%); 855 | 586; 5 (0.9%); 581 |
| ***B1. BP-03 status × BP-02 gap (>10 minutes between consecutive readings): arterial-line cases*** | | | |
| Flagged regardless: cases; with a >10-minute gap, n (%); without | 181; 20 (11.0%); 161 | 248; 24 (9.7%); 224 | 293; 12 (4.1%); 281 |
| Indeterminate: cases; with a >10-minute gap, n (%); without | 26; 11 (42.3%); 15 | 41; 16 (39.0%); 25 | 130; 21 (16.2%); 109 |
| Not flagged regardless: cases; with a >10-minute gap, n (%); without | 113; 2 (1.8%); 111 | 245; 6 (2.4%); 239 | 322; 3 (0.9%); 319 |
| ***B1. BP-03 status × BP-02 gap (>10 minutes between consecutive readings): other cases*** | | | |
| Flagged regardless: cases; with a >10-minute gap, n (%); without | 84; 13 (15.5%); 71 | 240; 44 (18.3%); 196 | 182; 16 (8.8%); 166 |
| Indeterminate: cases; with a >10-minute gap, n (%); without | 108; 46 (42.6%); 62 | 281; 121 (43.1%); 160 | 172; 25 (14.5%); 147 |
| Not flagged regardless: cases; with a >10-minute gap, n (%); without | 218; 2 (0.9%); 216 | 635; 19 (3.0%); 616 | 264; 2 (0.8%); 262 |
| ***B2. Longest interval between consecutive readings (L) and number of intervals >5 minutes (N5): all cases*** | | | |

| | Discovery cohort (MOVER) | Confirmation cohort (MOVER) | VitalDB |
| --- | --- | --- | --- |
| Flagged regardless: L, minutes, median (IQR); N5, median (IQR) | 6.0 (4.0–8.0); 1.0 (0.0–2.0) | 6.0 (5.0–8.0); 1.0 (0.0–3.0) | 5.0 (2.0–6.0); 0.0 (0.0–1.0) |
| time after the last reading (T), minutes, median (IQR); T >5 minutes, n | 5.0 (3.0–7.0); 119 | 5.0 (3.0–7.0); 208 | 10.7 (10.2–11.5); 445 |
| Indeterminate: L, minutes, median (IQR); N5, median (IQR) | 10.0 (7.0–16.0); 7.0 (2.2–11.0) | 10.0 (7.0–15.0); 7.0 (2.0–11.0) | 6.0 (3.0–8.0); 1.0 (0.0–1.0) |
| time after the last reading (T), minutes, median (IQR); T >5 minutes, n | 7.0 (4.0–10.0); 82 | 6.5 (3.0–10.0); 184 | 11.2 (10.4–12.5); 298 |
| Not flagged regardless: L, minutes, median (IQR); N5, median (IQR) | 6.0 (5.0–7.0); 1.0 (0.0–2.0) | 6.0 (5.0–7.0); 1.0 (0.0–2.0) | 5.0 (2.0–5.0); 0.0 (0.0–0.0) |
| time after the last reading (T), minutes, median (IQR); T >5 minutes, n | 5.0 (2.0–6.0); 124 | 4.0 (2.0–6.0); 304 | 10.7 (10.1–11.6); 552 |
| ***B2. Longest interval between consecutive readings (L) and number of intervals >5 minutes (N5): arterial-line cases*** | | | |
| Flagged regardless: L, minutes, median (IQR); N5, median (IQR) | 5.0 (4.0–8.0); 0.0 (0.0–1.0) | 5.0 (4.0–7.0); 0.0 (0.0–1.0) | 3.0 (2.0–5.0); 0.0 (0.0–0.0) |
| time after the last reading (T), minutes, median (IQR); T >5 minutes, n | 5.0 (3.0–7.0); 73 | 5.0 (2.8–8.0); 99 | 10.4 (9.8–10.7); 265 |
| Indeterminate: L, minutes, median (IQR); N5, median (IQR) | 9.0 (8.0–16.0); 1.5 (1.0–3.0) | 9.0 (6.0–15.0); 1.0 (1.0–2.0) | 3.0 (2.0–8.0); 0.0 (0.0–1.0) |
| time after the last reading (T), minutes, median (IQR); T >5 minutes, n | 6.5 (1.2–9.8); 15 | 8.0 (4.0–12.0); 27 | 10.4 (10.0–10.8); 127 |
| Not flagged regardless: L, minutes, median (IQR); N5, median (IQR) | 5.0 (4.0–6.0); 0.0 (0.0–1.0) | 5.0 (4.0–6.0); 0.0 (0.0–1.0) | 2.0 (2.0–4.0); 0.0 (0.0–0.0) |
| time after the last reading (T), minutes, median (IQR); T >5 minutes, n | 4.0 (2.0–6.0); 42 | 4.0 (1.0–6.0); 62 | 10.3 (9.9–10.7); 299 |
| ***B2. Longest interval between consecutive readings (L) and number of intervals >5 minutes (N5): other cases*** | | | |
| Flagged regardless: L, minutes, median (IQR); N5, median (IQR) | 7.0 (6.0–9.0); 2.0 (1.0–6.2) | 7.0 (6.0–10.0); 3.0 (1.0–7.0) | 6.0 (5.0–8.0); 1.0 (0.0–1.0) |
| time after the last reading (T), minutes, median (IQR); T >5 minutes, n | 6.0 (3.0–7.2); 46 | 5.0 (3.0–7.0); 109 | 11.7 (11.0–12.6); 180 |
| Indeterminate: L, minutes, median (IQR); N5, median (IQR) | 10.0 (7.0–16.0); 8.0 (4.0–12.0) | 10.0 (8.0–15.0); 8.0 (3.0–11.0) | 7.0 (5.0–8.0); 1.0 (0.0–2.0) |
| time after the last reading (T), minutes, median (IQR); T >5 minutes, n | 7.0 (4.0–10.2); 67 | 6.0 (3.0–9.0); 157 | 12.2 (11.3–13.3); 171 |
| Not flagged regardless: L, minutes, median (IQR); N5, median (IQR) | 6.0 (5.0–7.0); 1.0 (0.0–2.0) | 6.0 (5.0–7.0); 1.0 (0.0–2.0) | 5.0 (5.0–6.0); 0.0 (0.0–1.0) |
| time after the last reading (T), minutes, median (IQR); T >5 minutes, n | 5.0 (2.0–6.0); 82 | 5.0 (2.5–7.0); 242 | 11.8 (10.9–12.6); 253 |
| ***B3. Indeterminate cases by the longest interval between consecutive readings*** | | | |
| All cases: indeterminate, n | 134 | 322 | 302 |
| longest interval ≤5 minutes (uncovered time only after the last reading), n (%) | 6 (4.5%) | 20 (6.2%) | 149 (49.3%) |
| **longest interval >5 and ≤10 minutes (below the >10-minute interval criterion used to** | 71 (53.0%) | 165 (51.2%) | 107 (35.4%) |

| | Discovery cohort (MOVER) | Confirmation cohort (MOVER) | VitalDB |
|---|---|---|---|
| **approximate BP-02), n (%)** | | | |
| longest interval >10 minutes (meeting the >10-minute interval criterion used to approximate BP-02), n (%) | 57 (42.5%) | 137 (42.5%) | 46 (15.2%) |
| Arterial-line cases: indeterminate, n | 26 | 41 | 130 |
| longest interval ≤5 minutes (uncovered time only after the last reading), n (%) | 3 (11.5%) | 10 (24.4%) | 86 (66.2%) |
| **longest interval >5 and ≤10 minutes (below the >10-minute interval criterion used to approximate BP-02), n (%)** | 12 (46.2%) | 15 (36.6%) | 23 (17.7%) |
| longest interval >10 minutes (meeting the >10-minute interval criterion used to approximate BP-02), n (%) | 11 (42.3%) | 16 (39.0%) | 21 (16.2%) |
| Other cases: indeterminate, n | 108 | 281 | 172 |
| longest interval ≤5 minutes (uncovered time only after the last reading), n (%) | 3 (2.8%) | 10 (3.6%) | 63 (36.6%) |
| **longest interval >5 and ≤10 minutes (below the >10-minute interval criterion used to approximate BP-02), n (%)** | 59 (54.6%) | 150 (53.4%) | 84 (48.8%) |
| longest interval >10 minutes (meeting the >10-minute interval criterion used to approximate BP-02), n (%) | 46 (42.6%) | 121 (43.1%) | 25 (14.5%) |
| ***B4. Intervals between consecutive cuff readings, other (non-arterial-line) cases*** | | | |
| Indeterminate: cases; cases with ≥1 cuff interval; intervals | 108; 108; 7,233 | 281; 281; 17,015 | 172; 172; 11,940 |
| interval, minutes, median (IQR) | 4.0 (3.0–5.0) | 4.0 (3.0–5.0) | 2.0 (2.0–3.0) |
| intervals >5 minutes, n (% of intervals) | 929 (12.8%) | 2,282 (13.4%) | 223 (1.9%) |
| Determinable (flagged or not flagged regardless): cases; cases with ≥1 cuff interval; intervals | 302; 302; 23,845 | 875; 875; 64,719 | 446; 446; 32,171 |
| interval, minutes, median (IQR) | 3.0 (3.0–4.0) | 3.0 (3.0–5.0) | 2.0 (2.0–3.0) |
| intervals >5 minutes, n (% of intervals) | 739 (3.1%) | 2,113 (3.3%) | 292 (0.9%) |

*Post hoc description (plan, public code repository: protocol/U34_plan.md, tag u34-plan-r1); exposure data only; no tests. Table A uses the registered per-case results of module M (v3-real-r1) without recomputing exposure; the number of indeterminate cases equals module M item 4 in every row. Indeterminate:* $H \le 15 < H + U$*, where* $H$ *is the minutes below 65 mmHg and* $U$ *the uncovered minutes in the window.*

*Under the rules,* $D = 15 - H$ *is the number of minutes a case falls short of being flagged: an indeterminate case would be flagged if more than* $D$ *of its uncovered minutes were below 65 mmHg.* $D$ *is not the probability that hypotension actually occurred in the gaps.*

*IQR, interquartile range. VitalDB minutes are not whole numbers (per-minute series and window limits not on whole minutes).*

*Table B: readings and window of the specification combination (valid readings 20–200 mmHg, both sources combined; MOVER readings at whole minutes as in the registered rule; VitalDB per-minute series). BP-02 (MPOG SDF Appendix 2, Version 2020, document pages 9–10) records a gap when more than ten minutes pass between consecutive blood-pressure readings, invasive or non-invasive; its window was approximated by the specification window (no data-capture times in either database), and its exclusions were not applied (same cases as module M item 4). The time after the last reading is not a gap under BP-02 but counts toward U under BP-03. BP-02 was not reconstructed in full; only its gap criterion was applied.*

*Intervals are calculated between readings as recorded in the databases; they do not represent actual clinical measurement frequency and cannot be used to judge compliance with monitoring standards.*

#### S11.6 Pass rates in the case pools by implementation (post hoc)

*Note.* Five-minute-median values in this section were updated after the correction described in Supplement S2 (tag u42-d3fix-r1).

Post hoc and descriptive, using exposure data only (plan, public code repository: protocol/U35_plan.md, committed before running; tags u35-plan-r1 and u35-r1; two independent runs byte-identical). Original registered outputs are archived; median-branch values shown here incorporate correction u42-d3fix-r1.

**Case-pool BP-03 pass rates by implementation (U35, post hoc; exposure data only).**

**Table A. Population: eligible cases (as defined in an earlier whole-database analysis of exposure data, U9b, October 2026; Supplementary File 2, A2) and the approximate BP-03 exclusions, applied in order**

| Step | MOVER: cases; patients | VitalDB: cases; patients |
| --- | --- | --- |
| All cases in the database (MOVER: EPIC cases, unique LOG_ID) | 64,354; 39,683 | 6,388; 6,090 |

| Step | MOVER: cases; patients | VitalDB: cases; patients |
| --- | --- | --- |
| With an arterial-pressure track, Solar8000/ART_MBP (VitalDB only) | — | 3,724; 3,579 |
| Arterial track downloaded and readable (VitalDB only) | — | 3,724; 3,579 |
| Age ≥18 years | 64,320; 39,661 | 3,683; 3,547 |
| Valid time window (MOVER: in/out of room, else anesthesia start/end; VitalDB: anesthesia start/end) | 59,105; 38,679 | 3,682; 3,546 |
| Blood-pressure readings in the window | 55,775; 36,949 | 3,682; 3,546 |
| Adequate blood-pressure data (≥10 readings, ≥50% coverage): eligible | 52,461; 35,577 | 3,653; 3,520 |
| Excluded: Anesthesia type not general, neuraxial, MAC or regional (inclusion) | meet 737; removed 737; left 51,724; 35,400 | meet 0; removed 0; left 3,653; 3,520 |
| Excluded: ASA 5 or 6 | meet 535; removed 532; left 51,192; 35,238 | meet 11; removed 11; left 3,642; 3,519 |
| Excluded: Highest preoperative MAP <65 mmHg (MOVER only; U33 G1) | meet 58; removed 51; left 51,141; 35,216 | meet 0; removed 0; left 3,642; 3,519 |
| Excluded: Labour analgesia (name rule) | meet 0; removed 0; left 51,141; 35,216 | meet 0; removed 0; left 3,642; 3,519 |
| Excluded: Organ procurement (name rule, U31F) | meet 389; removed 380; left 50,761; 34,961 | meet 0; removed 0; left 3,642; 3,519 |
| Excluded: Cardiac surgery (name rule, U31F) | meet 821; removed 804; left 49,957; 34,441 | meet 0; removed 0; left 3,642; 3,519 |
| Excluded: Heart, liver or lung transplant (name rule) | meet 0; removed 0; left 49,957; 34,441 | meet 98; removed 98; left 3,544; 3,434 |
| Excluded: Specification window not defined (measure end before start, or no reading) | meet 1; removed 1; left 49,956; 34,441 | meet 0; removed 0; left 3,544; 3,434 |
| Excluded: Specification window not defined with the 2020 artifact rules (method 4) | meet 0; removed 0; left 49,956; 34,441 | meet 0; removed 0; left 3,544; 3,434 |
| Analyzed cases; patients; patients with ≥2 operations (their operations) | 49,956; 34,441; 8,545 (24,060) | 3,544; 3,434; 98 (208) |

#### Table B (MOVER). Case-pool BP-03 pass rate by implementation, >15 minutes (n = 49,956)

| Implementation | Pass rate, % (95% CI) | Flagged regardless / indeterminate / not flagged regardless | Lower bound (indeterminate counted as flagged), % (95% CI) | Difference from 1, percentage points (95% CI) | Cases whose pass status differs from 1: n (per 1,000); to pass / to fail | Pass rate ≥90%: rate; lower bound |
|---|---|---|---|---|---|---|
| 1. Specification combination (registered approximation) | 74.73 (74.33–75.11) | 12,624 / 6,049 / 31,283 | 62.62 (62.17–63.04) | reference | reference | no; no |
| 2. Engine combination | 73.74 (73.34–74.14) | 13,116 / 10,159 / 26,681 | 53.41 (52.93–53.88) | -0.98 (-1.10 to -0.87) | 872 (17.5); 190 / 682 | no; no |
| 3. Specification combination; sources carried forward separately, then the higher value | 76.26 (75.87–76.65) | 11,859 / 6,094 / 32,003 | 64.06 (63.59–64.48) | +1.53 (+1.42 to +1.64) | 765 (15.3); 765 / 0 | no; no |
| 4. Specification combination; 2020 public artifact rules (U33 G2) | 75.26 (74.86–75.64) | 12,361 / 6,089 / 31,506 | 63.07 (62.61–63.49) | +0.53 (+0.46 to +0.60) | 317 (6.3); 290 / 27 | no; no |
| 5. Specification combination; five-minute medians for arterial series (start 0) | 76.52 (76.14–76.90) | 11,729 / 6,932 / 31,295 | 62.65 (62.17–63.07) | +1.79 (+1.67 to +1.92) | 953 (19.1); 924 / 29 | no; no |
| 6. Specification combination; carry-forward limit 15 minutes | 73.94 (73.54–74.34) | 13,019 / 1,035 / 35,902 | 71.87 (71.46–72.27) | -0.79 (-0.87 to -0.71) | 395 (7.9); 0 / 395 | no; no |

#### Table B (VitalDB). Case-pool BP-03 pass rate by implementation, >15 minutes (n = 3,544)

| Implementation | Pass rate, % (95% CI) | Flagged regardless / indeterminate / not flagged regardless | Lower bound (indeterminate counted as flagged), % (95% CI) | Difference from 1, percentage points (95% CI) | Cases whose pass status differs from 1: n (per 1,000); to pass / to fail | Pass rate ≥90%: rate; lower bound |
|---|---|---|---|---|---|---|
| 1. Specification combination (registered approximation) | 67.61 (65.95–69.11) | 1,148 / 561 / 1,835 | 51.78 (50.08–53.44) | reference | reference | no; no |
| 2. Engine combination | 65.80 (64.07–67.40) | 1,212 / 1,854 / 478 | 13.49 (12.39–14.61) | -1.81 (-2.40 to -1.24) | 108 (30.5); 22 / 86 | no; no |
| 3. Specification combination; sources carried forward separately, then the higher value | 69.75 (68.12–71.29) | 1,072 / 532 / 1,940 | 54.74 (53.03–56.47) | +2.14 (+1.72 to +2.62) | 76 (21.4); 76 / 0 | no; no |
| 4. Specification combination; 2020 public artifact rules (U33 G2) | 66.51 (64.89–68.02) | 1,187 / 552 / 1,805 | 50.93 (49.30–52.63) | -1.10 (-1.50 to -0.73) | 49 (13.8); 5 / 44 | no; no |
| 5. Specification combination; five-minute medians for arterial series (start 0) | 73.45 (71.91–74.96) | 941 / 1,001 / 1,602 | 45.20 (43.58–46.86) | +5.84 (+4.96 to +6.72) | 257 (72.5); 232 / 25 | no; no |
| 6. Specification combination; carry-forward limit 15 minutes | 66.96 (65.26–68.49) | 1,171 / 22 / 2,351 | 66.34 (64.64–67.88) | -0.65 (-0.93 to -0.40) | 23 (6.5); 0 / 23 | no; no |

*Scoring thresholds of a regional pay-for-performance program for this measure (reference 29 of the main text; ASPIRE performance index scorecards, cohorts 1–4, measure 6, BP 03): 25, 15 and 10 points at pass rates of at least 90%, 85% and 80% in 2020, and of at least 87%, 85% and 80% in 2021; read from the scorecards by the first author on 25 October 2026.*

#### Table C. MOVER minus VitalDB, by implementation (description only; the populations differ)

| Implementation | MOVER, % | VitalDB, % | Difference, percentage points (95% CI) |
| --- | --- | --- | --- |
| 1. Specification combination (registered approximation) | 74.7 | 67.6 | +7.12 (+5.52 to +8.89) |
| 2. Engine combination | 73.7 | 65.8 | +7.94 (+6.27 to +9.73) |
| 3. Specification combination; sources carried forward separately, then the higher value | 76.3 | 69.8 | +6.51 (+4.91 to +8.23) |
| 4. Specification combination; 2020 public artifact rules (U33 G2) | 75.3 | 66.5 | +8.75 (+7.16 to +10.47) |
| 5. Specification combination; five-minute medians for arterial series (start 0) | 76.5 | 73.4 | +3.07 (+1.49 to +4.67) |
| 6. Specification combination; carry-forward limit 15 minutes | 73.9 | 67.0 | +6.98 (+5.34 to +8.72) |
| Range of the difference across implementations | | | +3.07 to +8.75 |

#### Table D. Implementation checks

| Check | Result |
| --- | --- |
| Eligible population rebuilt with the U9b definition: every step equals the U9b flow | MOVER 52,461 cases; VitalDB 3,653 cases (identical at every step) |
| Engine combination reproduces the frozen engine (bp_metrics, carry-forward 15) case by case, minutes below 65 and arterial source | all eligible cases (MOVER 52,461; VitalDB 3,653) |
| Discovery cohort (MOVER): cases in the eligible population, of 730 (arterial line); methods 1, 2, 3, 5 and 6 identical to the registered per-case results (5 and 6: arterial-line cases) | 730 (320); identical |
| Discovery cohort (MOVER): method 4, three-state counts equal U33 G2 (item 4, specification combination, all / arterial / other) | identical |
| Confirmation cohort (MOVER): cases in the eligible population, of 1,690 (arterial line); methods 1, 2, 3, 5 and 6 identical to the registered per-case results (5 and 6: arterial-line cases) | 1,690 (534); identical |
| Confirmation cohort (MOVER): method 4, three-state counts equal U33 G2 (item 4, specification combination, all / arterial / other) | identical |
| VitalDB main cohort: cases in the eligible population, of 1,363 (arterial line); methods 1, 2, 3, 5 and 6 identical to the registered per-case results (5 and 6: arterial-line cases) | 779 (745); identical |
| VitalDB main cohort: method 4, three-state counts equal U33 G2 (item 4, specification combination, all / arterial / other) | not comparable: not all cohort cases are in the eligible population |

*Post hoc measurement-level demonstration (plan, public code repository: protocol/U35_plan.md, tag u35-plan-r1); exposure data only; no tests. It does not evaluate any institution's quality of care, and these differences in the flagged proportion are not changes in clinician or hospital scores, which depend on attribution and each clinician's share of arterial-line cases. Dates are shifted per patient, and the specification is approximated. Results refer to the case pools, not to a hospital.*

*Pass: cumulative time with MAP <65 mmHg not exceeding 15 minutes (not flagged). Flagged regardless: $H > 15$; indeterminate: $H \leq 15 < H + U$; not flagged regardless: $H + U \leq 15$ (H, minutes below 65; U, uncovered minutes). Every implementation uses the frozen module M functions; method 3 uses the frozen order-sensitivity option, method 4 the 2020 public artifact rules as in U33 (VitalDB: applicable parts only), method 5 changes arterial-line cases only.*

*Threshold: the 2020 public specification lists "Threshold" "90%" for BP-03 (MPOG SDF Appendix 2, Version 2020, document page 14). Pass rates ≥90% are treated as meeting it; threshold crossings are described, not tested.*

*The 95% CIs were derived from 2,000 patient-level bootstrap resamples, including all operations of each sampled patient (post hoc, U41b, rerun after the Supplement S2.8 correction; tags u41b-cluster-r1 and u42-d3fix-r1). In MOVER, 8,545 of 34,441 patients (24.8%) had two or more analyzed operations. Values in the columns with these intervals are given to two decimals, as reported by U41b. Table E compares these bootstrap intervals with formula-based intervals treating operations as independent: Wilson for rates, Newcombe (1998) method 10 for paired differences and Newcombe hybrid score for the difference between databases.*

*VitalDB: local blood-pressure data exist only for cases with an arterial-pressure track (downloaded in U9b), so the VitalDB population is adequate adult cases with an arterial track; MOVER includes all monitoring methods. The two databases differ in case mix and population definition; differences between them are not quality comparisons.*

*Stratification by surgical service unit was not possible: MOVER has no department or service field.*

*VitalDB sample restricted to cases with an arterial channel; the difference between MOVER and VitalDB is not a quality comparison; these case-level computations are not official clinician or institutional scores, rankings or payments.*

#### Table E. Intervals that treat operations as independent (Wilson, Newcombe) and patient-level cluster bootstrap intervals (U41b, post hoc; after the correction of Supplement S2.8)

| Database | Implementation | Quantity | Point estimate, % | Original interval (95%) | Patient-cluster bootstrap interval (95%) | Width ratio (cluster / original) | Contains 0: original → cluster |
|---|---|---|---|---|---|---|---|
| MOVER | 1. Specification combination (registered approximation) | Pass rate | 74.73 | 74.73 (74.35 to 75.11) | 74.73 (74.33 to 75.11) | 1.02 | — |
| MOVER | 1. Specification combination (registered approximation) | Flagged regardless | 25.27 | 25.27 (24.89 to 25.65) | 25.27 (24.89 to 25.67) | 1.02 | — |
| MOVER | 1. Specification combination (registered approximation) | Indeterminate | 12.11 | 12.11 (11.83 to 12.40) | 12.11 (11.82 to 12.40) | 1.02 | — |
| MOVER | 1. Specification combination (registered approximation) | Not flagged regardless | 62.62 | 62.62 (62.20 to 63.04) | 62.62 (62.17 to 63.04) | 1.02 | — |
| MOVER | 2. Engine combination | Pass rate | 73.74 | 73.74 (73.36 to 74.13) | 73.74 (73.34 to 74.14) | 1.04 | — |
| MOVER | 2. Engine combination | Flagged regardless | 26.26 | 26.26 (25.87 to 26.64) | 26.26 (25.86 to 26.66) | 1.04 | — |
| MOVER | 2. Engine combination | Indeterminate | 20.34 | 20.34 (19.99 to 20.69) | 20.34 (19.97 to 20.69) | 1.01 | — |
| MOVER | 2. Engine combination | Not flagged regardless | 53.41 | 53.41 (52.97 to 53.85) | 53.41 (52.93 to 53.88) | 1.09 | — |
| MOVER | 2. Engine combination | Pass rate: difference from 1 | -0.98 | -0.98 (-1.10 to -0.87) | -0.98 (-1.10 to -0.87) | 1.00 | excludes 0 → excludes 0 |
| MOVER | 3. Specification combination; sources carried forward separately, then the higher value | Pass rate | 76.26 | 76.26 (75.89 to 76.63) | 76.26 (75.87 to 76.65) | 1.04 | — |
| MOVER | 3. Specification combination; sources carried forward separately, then the higher value | Flagged regardless | 23.74 | 23.74 (23.37 to 24.11) | 23.74 (23.35 to 24.13) | 1.04 | — |
| MOVER | 3. Specification combination; sources carried forward separately, then the higher value | Indeterminate | 12.20 | 12.20 (11.91 to 12.49) | 12.20 (11.91 to 12.49) | 1.02 | — |
| MOVER | 3. Specification combination; sources carried forward separately, then the higher value | Not flagged regardless | 64.06 | 64.06 (63.64 to 64.48) | 64.06 (63.59 to 64.48) | 1.05 | — |
| MOVER | 3. Specification combination; sources carried forward separately, then the higher value | Pass rate: difference from 1 | +1.53 | +1.53 (+1.42 to +1.64) | +1.53 (+1.42 to +1.64) | 0.98 | excludes 0 → excludes 0 |
| MOVER | 4. Specification combination; 2020 public artifact rules (U33 G2) | Pass rate | 75.26 | 75.26 (74.88 to 75.63) | 75.26 (74.86 to 75.64) | 1.03 | — |
| MOVER | 4. Specification combination; 2020 public artifact rules (U33 G2) | Flagged regardless | 24.74 | 24.74 (24.37 to 25.12) | 24.74 (24.36 to 25.14) | 1.03 | — |
| MOVER | 4. Specification combination; 2020 public artifact rules (U33 G2) | Indeterminate | 12.19 | 12.19 (11.90 to 12.48) | 12.19 (11.89 to 12.48) | 1.03 | — |

| Database | Implementation | Quantity | Point estimate, % | Original interval (95%) | Patient-cluster bootstrap interval (95%) | Width ratio (cluster / original) | Contains 0: original → cluster |
|---|---|---|---|---|---|---|---|
| MOVER | 4. Specification combination; 2020 public artifact rules (U33 G2) | Not flagged regardless | 63.07 | 63.07 (62.64 to 63.49) | 63.07 (62.61 to 63.49) | 1.04 | — |
| MOVER | 4. Specification combination; 2020 public artifact rules (U33 G2) | Pass rate: difference from 1 | +0.53 | +0.53 (+0.46 to +0.60) | +0.53 (+0.46 to +0.60) | 0.97 | excludes 0 → excludes 0 |
| MOVER | 5. Specification combination; five-minute medians for arterial series (start 0) | Pass rate | 76.52 | 76.52 (76.15 to 76.89) | 76.52 (76.14 to 76.90) | 1.02 | — |
| MOVER | 5. Specification combination; five-minute medians for arterial series (start 0) | Flagged regardless | 23.48 | 23.48 (23.11 to 23.85) | 23.48 (23.10 to 23.86) | 1.02 | — |
| MOVER | 5. Specification combination; five-minute medians for arterial series (start 0) | Indeterminate | 13.88 | 13.88 (13.58 to 14.18) | 13.88 (13.54 to 14.19) | 1.07 | — |
| MOVER | 5. Specification combination; five-minute medians for arterial series (start 0) | Not flagged regardless | 62.65 | 62.65 (62.22 to 63.07) | 62.65 (62.17 to 63.07) | 1.06 | — |
| MOVER | 5. Specification combination; five-minute medians for arterial series (start 0) | Pass rate: difference from 1 | +1.79 | +1.79 (+1.67 to +1.91) | +1.79 (+1.67 to +1.92) | 1.04 | excludes 0 → excludes 0 |
| MOVER | 6. Specification combination; carry-forward limit 15 minutes | Pass rate | 73.94 | 73.94 (73.55 to 74.32) | 73.94 (73.54 to 74.34) | 1.04 | — |
| MOVER | 6. Specification combination; carry-forward limit 15 minutes | Flagged regardless | 26.06 | 26.06 (25.68 to 26.45) | 26.06 (25.66 to 26.46) | 1.04 | — |
| MOVER | 6. Specification combination; carry-forward limit 15 minutes | Indeterminate | 2.07 | 2.07 (1.95 to 2.20) | 2.07 (1.94 to 2.20) | 1.03 | — |
| MOVER | 6. Specification combination; carry-forward limit 15 minutes | Not flagged regardless | 71.87 | 71.87 (71.47 to 72.26) | 71.87 (71.46 to 72.27) | 1.02 | — |
| MOVER | 6. Specification combination; carry-forward limit 15 minutes | Pass rate: difference from 1 | -0.79 | -0.79 (-0.87 to -0.71) | -0.79 (-0.87 to -0.71) | 1.00 | excludes 0 → excludes 0 |
| VitalDB | 1. Specification combination (registered approximation) | Pass rate | 67.61 | 67.61 (66.05 to 69.13) | 67.61 (65.95 to 69.11) | 1.03 | — |
| VitalDB | 1. Specification combination (registered approximation) | Flagged regardless | 32.39 | 32.39 (30.87 to 33.95) | 32.39 (30.89 to 34.05) | 1.03 | — |
| VitalDB | 1. Specification combination (registered approximation) | Indeterminate | 15.83 | 15.83 (14.66 to 17.07) | 15.83 (14.60 to 16.99) | 1.00 | — |
| VitalDB | 1. Specification combination | Not flagged regardless | 51.78 | 51.78 (50.13 to 53.42) | 51.78 (50.08 to 53.44) | 1.02 | — |

| Database | Implementation | Quantity | Point estimate, % | Original interval (95%) | Patient-cluster bootstrap interval (95%) | Width ratio (cluster / original) | Contains 0: original → cluster |
|---|---|---|---|---|---|---|---|
| | (registered approximation) | | | | | | |
| VitalDB | 2. Engine combination | Pass rate | 65.80 | 65.80 (64.22 to 67.35) | 65.80 (64.07 to 67.40) | 1.07 | — |
| VitalDB | 2. Engine combination | Flagged regardless | 34.20 | 34.20 (32.65 to 35.78) | 34.20 (32.60 to 35.93) | 1.07 | — |
| VitalDB | 2. Engine combination | Indeterminate | 52.31 | 52.31 (50.67 to 53.95) | 52.31 (50.65 to 53.98) | 1.01 | — |
| VitalDB | 2. Engine combination | Not flagged regardless | 13.49 | 13.49 (12.40 to 14.65) | 13.49 (12.39 to 14.61) | 0.99 | — |
| VitalDB | 2. Engine combination | Pass rate: difference from 1 | -1.81 | -1.81 (-2.38 to -1.23) | -1.81 (-2.40 to -1.24) | 1.01 | excludes 0 → excludes 0 |
| VitalDB | 3. Specification combination; sources carried forward separately, then the higher value | Pass rate | 69.75 | 69.75 (68.22 to 71.24) | 69.75 (68.12 to 71.29) | 1.05 | — |
| VitalDB | 3. Specification combination; sources carried forward separately, then the higher value | Flagged regardless | 30.25 | 30.25 (28.76 to 31.78) | 30.25 (28.71 to 31.88) | 1.05 | — |
| VitalDB | 3. Specification combination; sources carried forward separately, then the higher value | Indeterminate | 15.01 | 15.01 (13.87 to 16.23) | 15.01 (13.87 to 16.25) | 1.01 | — |
| VitalDB | 3. Specification combination; sources carried forward separately, then the higher value | Not flagged regardless | 54.74 | 54.74 (53.10 to 56.37) | 54.74 (53.03 to 56.47) | 1.05 | — |
| VitalDB | 3. Specification combination; sources carried forward separately, then the higher value | Pass rate: difference from 1 | +2.14 | +2.14 (+1.67 to +2.62) | +2.14 (+1.72 to +2.62) | 0.94 | excludes 0 → excludes 0 |
| VitalDB | 4. Specification combination; 2020 public artifact rules (U33 G2) | Pass rate | 66.51 | 66.51 (64.94 to 68.04) | 66.51 (64.89 to 68.02) | 1.01 | — |
| VitalDB | 4. Specification combination; 2020 public artifact rules (U33 G2) | Flagged regardless | 33.49 | 33.49 (31.96 to 35.06) | 33.49 (31.98 to 35.11) | 1.01 | — |
| VitalDB | 4. Specification combination; 2020 public artifact rules (U33 G2) | Indeterminate | 15.58 | 15.58 (14.42 to 16.81) | 15.58 (14.37 to 16.75) | 1.00 | — |
| VitalDB | 4. Specification combination; 2020 public artifact rules (U33 G2) | Not flagged regardless | 50.93 | 50.93 (49.29 to 52.58) | 50.93 (49.30 to 52.63) | 1.01 | — |
| VitalDB | 4. Specification combination; 2020 public artifact rules (U33 G2) | Pass rate: difference from 1 | -1.10 | -1.10 (-1.49 to -0.71) | -1.10 (-1.50 to -0.73) | 0.99 | excludes 0 → excludes 0 |
| VitalDB | 5. Specification combination; five-minute medians for arterial series (start 0) | Pass rate | 73.45 | 73.45 (71.97 to 74.88) | 73.45 (71.91 to 74.96) | 1.05 | — |
| VitalDB | 5. Specification combination; five-minute | Flagged regardless | 26.55 | 26.55 (25.12 to 28.03) | 26.55 (25.04 to 28.09) | 1.05 | — |

| Database | Implementation | Quantity | Point estimate, % | Original interval (95%) | Patient-cluster bootstrap interval (95%) | Width ratio (cluster / original) | Contains 0: original → cluster |
|---|---|---|---|---|---|---|---|
| | medians for arterial series (start 0) | | | | | | |
| VitalDB | 5. Specification combination; five-minute medians for arterial series (start 0) | Indeterminate | 28.24 | 28.24 (26.79 to 29.75) | 28.24 (26.78 to 29.77) | 1.01 | — |
| VitalDB | 5. Specification combination; five-minute medians for arterial series (start 0) | Not flagged regardless | 45.20 | 45.20 (43.57 to 46.85) | 45.20 (43.58 to 46.86) | 1.00 | — |
| VitalDB | 5. Specification combination; five-minute medians for arterial series (start 0) | Pass rate: difference from 1 | +5.84 | +5.84 (+4.98 to +6.71) | +5.84 (+4.96 to +6.72) | 1.01 | excludes 0 → excludes 0 |
| VitalDB | 6. Specification combination; carry-forward limit 15 minutes | Pass rate | 66.96 | 66.96 (65.39 to 68.49) | 66.96 (65.26 to 68.49) | 1.04 | — |
| VitalDB | 6. Specification combination; carry-forward limit 15 minutes | Flagged regardless | 33.04 | 33.04 (31.51 to 34.61) | 33.04 (31.51 to 34.74) | 1.04 | — |
| VitalDB | 6. Specification combination; carry-forward limit 15 minutes | Indeterminate | 0.62 | 0.62 (0.41 to 0.94) | 0.62 (0.39 to 0.90) | 0.96 | — |
| VitalDB | 6. Specification combination; carry-forward limit 15 minutes | Not flagged regardless | 66.34 | 66.34 (64.76 to 67.87) | 66.34 (64.64 to 67.88) | 1.04 | — |
| VitalDB | 6. Specification combination; carry-forward limit 15 minutes | Pass rate: difference from 1 | -0.65 | -0.65 (-0.92 to -0.38) | -0.65 (-0.93 to -0.40) | 1.00 | excludes 0 → excludes 0 |
| MOVER−VitalDB | 1. Specification combination (registered approximation) | Pass rate: MOVER − VitalDB | +7.12 | +7.12 (+5.55 to +8.73) | +7.12 (+5.52 to +8.89) | 1.06 | excludes 0 → excludes 0 |
| MOVER−VitalDB | 2. Engine combination | Pass rate: MOVER − VitalDB | +7.94 | +7.94 (+6.35 to +9.57) | +7.94 (+6.27 to +9.73) | 1.08 | excludes 0 → excludes 0 |
| MOVER−VitalDB | 3. Specification combination; sources carried forward separately, then the higher value | Pass rate: MOVER − VitalDB | +6.51 | +6.51 (+4.97 to +8.09) | +6.51 (+4.91 to +8.23) | 1.06 | excludes 0 → excludes 0 |
| MOVER−VitalDB | 4. Specification combination; 2020 public artifact rules (U33 G2) | Pass rate: MOVER − VitalDB | +8.75 | +8.75 (+7.17 to +10.36) | +8.75 (+7.16 to +10.47) | 1.03 | excludes 0 → excludes 0 |
| MOVER−VitalDB | 5. Specification combination; five-minute medians for arterial series (start 0) | Pass rate: MOVER − VitalDB | +3.07 | +3.07 (+1.60 to +4.60) | +3.07 (+1.49 to +4.67) | 1.06 | excludes 0 → excludes 0 |
| MOVER−VitalDB | 6. Specification combination; carry-forward limit 15 minutes | Pass rate: MOVER − VitalDB | +6.98 | +6.98 (+5.40 to +8.59) | +6.98 (+5.34 to +8.72) | 1.06 | excludes 0 → excludes 0 |
| MOVER | 6. Specification combination; carry-forward | Indeterminate: | -10.04 | -10.04 (-10.30 to -9.78) | -10.04 (-10.31 to -9.77) | 1.01 | excludes 0 → |

| Database | Implementation | Quantity | Point estimate, % | Original interval (95%) | Patient-cluster bootstrap interval (95%) | Width ratio (cluster / original) | Contains 0: original → cluster |
|---|---|---|---|---|---|---|---|
| | limit 15 minutes | difference from 1 | | | | | excludes 0 |
| VitalDB | 6. Specification combination; carry-forward limit 15 minutes | Indeterminate: difference from 1 | -15.21 | -15.21 (-16.43 to -14.06) | -15.21 (-16.39 to -14.03) | 1.00 | excludes 0 → excludes 0 |
| VitalDB | 5. Specification combination; five-minute medians for arterial series (start 0) | Indeterminate: difference from 1 | +12.42 | +12.42 (+11.14 to +13.70) | +12.42 (+11.16 to +13.68) | 0.99 | excludes 0 → excludes 0 |

*Point estimates are from the original sample. Width ratio: width of the cluster interval divided by the width of the original interval. Across the 19 differences, no interval changed from excluding 0 to including it, or the reverse; width ratios were 0.96 to 1.09 for proportions and 0.94 to 1.08 for differences. Two independent runs were byte-identical.*

**Figure S11.6a.** Classification under the six implementations of Table B (post hoc): flagged regardless of uncovered time ($H > 15$ minutes), indeterminate ($H \leq 15 < H + U$) and not flagged regardless ($H + U \leq 15$), in the 49,956 eligible adult anesthetics in MOVER and the 3,544 VitalDB cases with an arterial channel. The two databases are shown in separate panels; their difference is not a quality comparison. Percentages below 4% are not printed (the counts are in Table B).

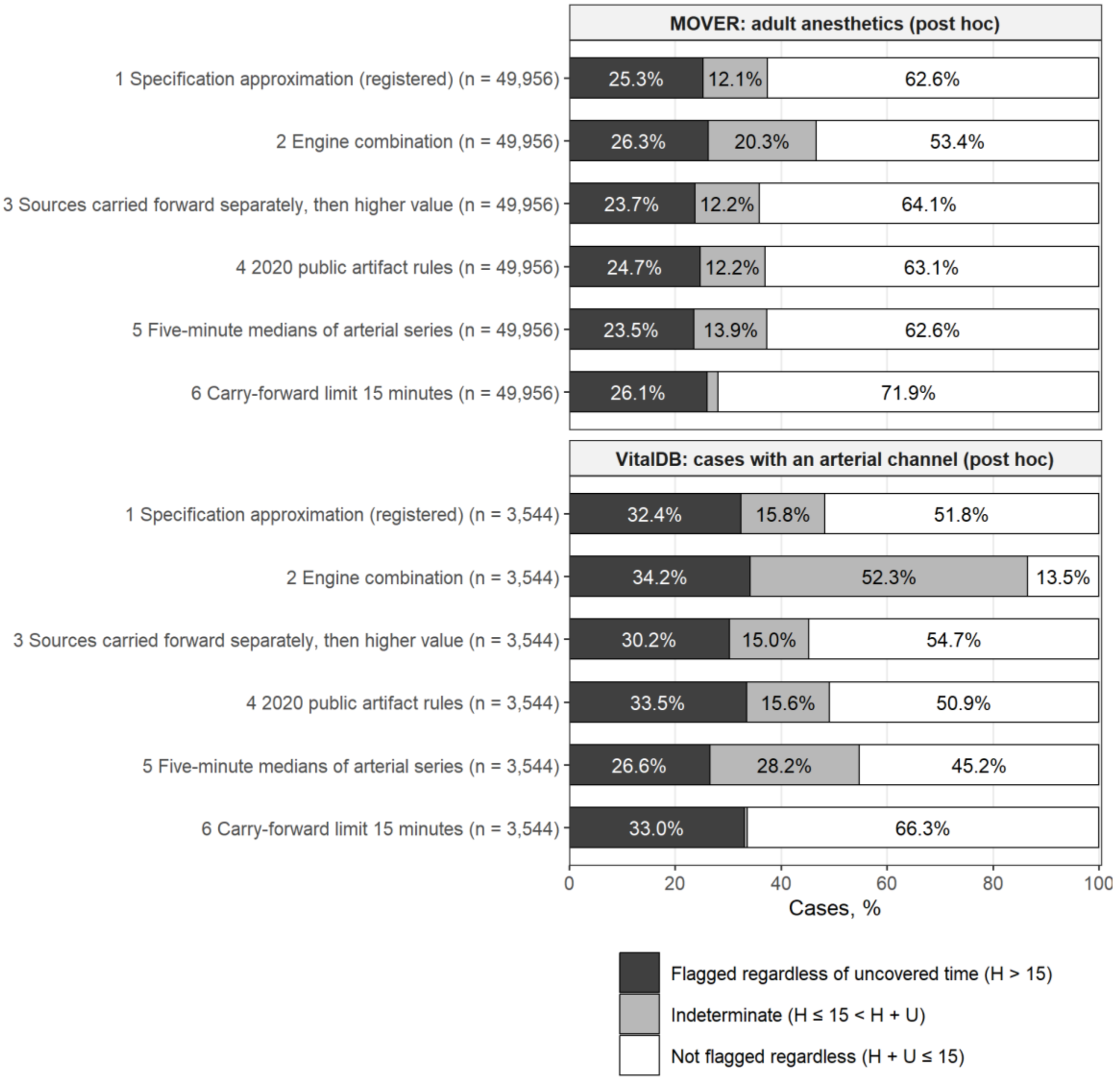

#### S11.7 Checklist before comparing the indicator across sites or record systems

**Box S1. Two kinds of uncertainty in a 15-minute hypotension indicator, and what to check (checks proposed by the authors; not a validated workflow, and not a change to any official scoring rule)**

**Two questions, which should not be merged under "instability":**

1. **Implementation sensitivity:** would the same case be classified differently under another plausible computation rule? Report paired reclassification in both directions and the net difference (Table 2; Supplement S11).
2. **Determinability:** under the rule in use, is the record sufficient to decide the classification? Report cases flagged, not flagged regardless of uncovered time, and indeterminate, using one denominator (Fig. 2).

**What was observed, and what to check first:**

| Observed | What to check first | Evidence in this study |
| --- | --- | --- |
| Flagged proportions differ between databases, sites or periods | The share of arterial-line cases first; then population, denominator, window, source rules and coverage, before any comparison of care | Under the specification approximation, 46.4% of arterial-line and 20.8% of other confirmation-cohort cases were flagged (56.6% and 20.5% in the discovery cohort, 39.3% and 29.4% in VitalDB; Table 2); the difference between the two databases ranged from 3.07 to 8.75 points with the implementation alone (case pools: 49,956 eligible adult anesthetics in MOVER and 3,544 VitalDB cases with an arterial channel; Supplement S11.6 methods) |
| The indicator changes after a change of monitor, record system or data interface | Storage resolution and any aggregation; artifact filter; order of combining sources and carry-forward; window limits | Five-minute median aggregation lowered the flagged proportion by 11.6 points in confirmation-cohort arterial-line cases and by 1.8 points in the eligible MOVER case pool; the 2020 public artifact rule lowered agreement with the research engine (kappa 0.910 to 0.861); the combining order changed it by 2.7 points (confirmation cohort) |
| The flagged proportion falls (or the pass rate rises) after a rule change | Whether the indeterminate share rose at the same time | In the VitalDB case pool, aggregation lowered the flagged proportion from 32.4% to 26.6% while the indeterminate share rose from 15.8% to 28.2% |
| Indeterminate cases fall sharply after a rule change | Whether the carry-forward limit was lengthened; if so, the fall reflects a stronger assumption that the last value persists, not more complete data | A 15-minute instead of a 5-minute limit cut the indeterminate share from 12.1% to 2.1% (MOVER case pool) and from 15.8% to 0.6% (VitalDB) while the flagged proportion changed by less than 1 point; in masked arterial records (post hoc), the same change lowered the indeterminate share by 12.4–14.7 points |

| Observed | What to check first | Evidence in this study |
| --- | --- | --- |
| | | while definite nonflagging of reference-flagged records rose by 1.0–2.8 points (Supplement S11.8) |
| Indeterminate cases rise after aggregation | The window-validity rule for aggregated values, and whether full-resolution data are kept | Of 65 confirmation-cohort arterial-line cases that lost the flag on aggregation, 48 (73.8%) became indeterminate |
| Many arterial-line cases are indeterminate | Whether the source rule discards available cuff readings; the carry-forward limit | With the same window and 15-minute carry-forward, using invasive readings only left 44.2% of arterial-line cases indeterminate, against 1.1% when the higher value was used |
| In an indeterminate case, all uncovered time follows the last reading | Whether the end of the recording and the end of the measure window agree | Among indeterminate cases under the specification approximation, all uncovered time followed the last reading in 149 of 302 (49.3%) in the VitalDB study cohort and in 20 of 322 (6.2%) in the confirmation cohort (same definition; not the case pools) |
| Cases with high record coverage are indeterminate | Whether coverage was computed with the measure's own window, source rule and carry-forward limit rather than with the eligibility rule | 17.0%, 16.8% and 21.0% of cases with ≥90% coverage under the engine rules were indeterminate under the specification approximation in the confirmation, discovery and VitalDB cohorts (post hoc; Supplement S11.9) |
| Cases fall below minimum recording requirements | Whether they can be computed at all, and how excluded and not computable cases enter the denominator | In the two MOVER cohorts, 172 of 2,010 (8.6%) and 57 of 823 (6.9%) operations at the blood-pressure selection step were not computable; counting the computable excluded operations would have raised the indeterminate proportion by 1.5 and 0.6 percentage points (post hoc; Supplement S11.10) |
| A case is not flagged but clinicians remain concerned | Continuous minutes below 65 mmHg and record coverage; an unflagged case may be indeterminate | 19.1% of confirmation-cohort cases were indeterminate; across the cohort, minutes added limited information to the flag (CH2), which does not show what minutes mean for an individual case |
| Results are attributed to clinicians | Whether minutes are counted per case or per clinician, and how handovers are handled | BP-03 attributes failure per clinician; this study counted per case |

"Flagged", "not flagged regardless" and "indeterminate" refer to the processing rules in use, not to physiological certainty. Intervals between recorded readings do not show whether clinical monitoring standards were met. This study does not show which carry-forward limit is appropriate, and it does not support reclassifying indeterminate cases as failures or removing them from the denominator. Five-minute median storage was examined as a stress scenario; we have no evidence that systems reporting these measures store aggregated values. Source-combination order can also shift flagged proportions when comparing results across implementations.

#### S11.8 Record-masking stress test (post hoc)

*Note.* Tables S11.8a to S11.8i are taken from the exact-count version of the U44 report (repository file `manuscript/_supp_parts/U44_results_exact.md`, tag u44-r1), translated without changing any number; additional tables, program checks and the run record are in Supplementary File 2, A13. Percentages with two decimals are as reported; the main text gives the same unrounded values to one decimal.

**Purpose.** The determinability analysis treats every uncovered minute as possibly below 65 mmHg, whereas minutes filled by carry-forward count as covered. Even a definite classification can therefore be wrong when carry-forward undercounts or overcounts hypotensive minutes. This post hoc analysis, proposed after the registered and earlier post hoc results were known and using exposure data only, measured how often definite classifications under the specification algorithm disagreed with a near-complete arterial record when realistic gaps were imposed. The plan (written in Chinese; repository file `protocol/U44_plan.md`, tag u44-plan-r1) and a document fixing how results would be presented (`protocol/U44_presentation_commitment.md`, tag u44-present-r1) were committed before any result was produced (Supplement S2).

**Reference records.** Arterial-line cases of the three cohorts whose arterial record covered every minute of the monitoring period, defined as the time from the first to the last arterial reading within the specification window, with each reading extended for at most 2 minutes (reference R1 of plan v1.1) and a monitoring period of at least 60 minutes. Href is the number of minutes below 65 mmHg in R1, and a reference-flagged case has Href above 15. Because the monitoring period starts at the first arterial reading, the reference classification is not the case's BP-03 classification and is not compared with it.

**Masking and computation.** Timing scenarios sampled the reconstructed arterial series at one value per minute and gap scenarios removed readings; the specification's carry-forward was rerun on the arterial source alone. The window was fixed at the reference monitoring period, nothing was filtered after masking, and replicates with no remaining reading stayed in the denominator. Because retained values were unchanged, a 1-minute carry-forward limit cannot produce a wrong definite classification; any reference value outside H to H + U at a longer limit reflects carry-forward. Lengthening the limit can only fill unknown time, so H cannot fall, H + U cannot rise and a definite classification cannot change; the direction of the paired differences between limits is therefore fixed by construction, and only their size is informative. Both properties were checked in every replicate of S0 to S3 and their variants. All six limits (1, 2, 3, 5, 10 and 15 minutes) used the same stored masks.

**Scenarios.** - S0, no masking (check). - S1, one value every 3 or every 5 minutes, at every starting offset. - S2 (primary), the recorded cuff times from a cuff-monitored MOVER case in a patient outside the study cohorts (38,024 operations, 27,904 patients), aligned at the start of the specification window and drawn from the 200 donors closest in window length among those long enough, with R1 values taken at those minutes. - S2 shifted, as S2 with the donor's time axis shifted by a random number of minutes. - S2b, donor-specific sampling in which each next interval was drawn from the same donor's intervals that followed a value in the same blood-pressure category (<55, 55–64 or ≥65 mmHg) as the value just obtained, without looking at the reference between readings. Censored intervals were handled by redistribution to the right within the applicable interval set, with prespecified pooling and stopping rules when donor-specific or pooled tail support was insufficient. - S2c, the same number of readings as each S2b replicate, evenly spaced over the monitoring period. - S3, one gap of 5, 10 or 20 minutes at a random position. - S4, in reference-flagged cases, the shortest single gap (1 to 30 minutes, every start) that made the case not flagged regardless, with 5-minute carry-forward.

VitalDB cuff records were not used as donors because consecutive identical values had been merged during our extraction (adjacent identical values 0.0%, against 7.8% among MOVER donors), so VitalDB reference cases used MOVER donors.

**Replicates and uncertainty.** In scenarios with random masks, each case received R masked replicates, with $R = \max(20, \lceil 10{,}000 / \text{number of reference-flagged cases} \rceil)$: 79, 114 and 45 in the confirmation, discovery and VitalDB cohorts. Proportions were averaged within each case and then across cases. 95% CIs come from 2,000 bootstrap resamples of patients; Monte Carlo standard errors are reported separately and not combined with them. Masks were generated once, stored with SHA-256 hashes and shared by all carry-forward limits, and two independent runs gave byte-identical files.

**Primary measure.** In S2 with 5-minute carry-forward, the proportion of masked replicates of reference-flagged records classified as not flagged regardless. Its position in the main text was fixed before any result was produced.

**Interpretation.** - The results describe disagreement with a near-complete arterial record under transplanted cuff recording times, not missed hypotension in patients. Recording intervals need not equal measurement intervals, cuff measurement error was not simulated, and applying cuff timing to arterial-line cases is itself an assumption. - For VitalDB, the analysis tests VitalDB arterial records under MOVER recording times; it is not an external validation of cuff measurement practice. - Replicates improve simulation precision without increasing the number of patients (127, 88 and 225 reference-flagged patients). The bootstrap intervals do not include uncertainty from the choice of donor pool, and restricting the analysis to cases with at least 50 candidate donors changes the population. - Eligible cases were 55.8%, 55.6% and 81.6% of arterial-line cases. The reweighted analysis adjusts only for measured differences between eligible and other arterial-line cases; it cannot recover their unobserved reference minutes or extend the results to cuff-monitored cases. - S2c matches the number of readings but still differs from S2b in regularity and the position of the first and last readings, so the difference between S2b and S2c alone does not isolate blood-pressure-driven sampling. - Panels A and B differ in population and reference and do not identify an appropriate carry-forward limit. - Four quantities are distinct: interquartile ranges describe distributions, bootstrap CIs describe patient-level uncertainty, Monte Carlo standard errors describe simulation error, and $H$ to $H + U$ is the range under the rules in use, not a confidence interval. - Masking of near-complete records has been used to evaluate gap handling in intensive care data, where random masking understated reconstruction error relative to structured gaps (Li et al., reference 22 of the main text; Poette et al., 2026); error rates estimated in a fully covered reference subset transport to other cases only under conditional-independence assumptions (Ross et al., 2026). We did not find a study that varied the carry-forward limit or applied masking to a case-level intraoperative indicator.

Tables S11.8a to S11.8i follow.

#### Table S11.8a. Reference cases: eligibility, and eligible against ineligible arterial-line cases (U44 report, section 1)

| | Confirmation cohort | Discovery cohort | VitalDB |
| --- | --- | --- | --- |
| Cases | 1,690 | 730 | 1,363 |
| Specification window defined | 1,690 | 730 | 1,363 |
| Arterial-line cases | 534 | 320 | 745 |
| Ineligible: specification window not defined | 0 | 0 | 0 |
| Ineligible: no arterial reading in the specification window | 0 | 0 | 0 |
| Ineligible: one arterial reading only | 0 | 0 | 0 |
| Ineligible: gaps in R1 (U_R1 > 0) | 236 | 142 | 137 |
| Ineligible: full coverage but monitoring period <60 minutes | 0 | 0 | 0 |
| **Eligible reference cases** (full coverage, monitoring period ≥60 minutes) | 298 | 178 | 608 |
| Patients | 298 | 178 | 608 |
| Reference-flagged (Href > 15) | 127 | 88 | 225 |
| Reference-flagged patients | 127 | 88 | 225 |
| Href ≥ 15 (sensitivity analysis) | 132 | 90 | 236 |
| Href 10–20 minutes | 47 | 19 | 146 |
| R (masked replicates per case) | 79 | 114 | 45 |

| Cohort | Group | Cases | Monitoring period, min | Case duration (specification window), min | Full-resolution specification classification: flagged / not flagged regardless / indeterminate | Minutes below 65 mmHg | Longest interval between arterial readings, min |
|---|---|---|---|---|---|---|---|
| Confirmation cohort | Eligible | 298 | 349.0 (228.0–498.5) | 373.0 (258.0–524.5) | 133 / 149 / 16 | 13.0 (2.2–31.0) | 2.0 (1.0–2.0) |
| Confirmation cohort | Ineligible | 236 | 417.0 (288.2–607.2) | 447.0 (309.5–626.8) | 115 / 96 / 25 | 14.5 (6.0–38.2) | 4.0 (3.0–8.0) |
| Discovery cohort | Eligible | 178 | 396.0 (286.8–588.8) | 433.5 (311.2–617.5) | 90 / 78 / 10 | 17.0 (5.0–50.0) | 2.0 (2.0–2.0) |
| Discovery cohort | Ineligible | 142 | 536.5 (375.0–658.5) | 564.0 (406.5–688.5) | 91 / 35 / 16 | 22.0 (11.2–49.8) | 4.0 (3.0–9.0) |
| VitalDB | Eligible | 608 | 239.0 (184.8–294.2) | 258.7 (202.9–314.6) | 228 / 268 / 112 | 10.0 (4.0–24.0) | 1.0 (1.0–1.0) |
| VitalDB | Ineligible | 137 | 267.0 (202.0–321.0) | 278.6 (214.6–339.9) | 65 / 54 / 18 | 15.0 (6.0–29.0) | 5.0 (3.0–8.0) |

*Medians (IQR). The full-resolution specification classification and minutes below 65 mmHg come from the registered specification combination (full resolution, 5-minute carry-forward). Monitoring periods and the longest interval are not defined for cases with fewer than two arterial readings.*

#### Table S11.8b. Primary measure and paired differences between carry-forward limits (M3) in S2 (U44 report, sections 3 and 5)

*Primary measure (U44 report, section 3)*

| Cohort | Reference-flagged patients | Replicates per case, R | Estimate (95% CI) | MCSE, percentage points |
| --- | --- | --- | --- | --- |
| Confirmation cohort | 127 | 79 | 1.26% (0.75–1.84) | 0.11 |
| Discovery cohort | 88 | 114 | 0.81% (0.08–1.92) | 0.08 |
| VitalDB | 225 | 45 | 1.95% (1.32–2.64) | 0.13 |

*M3 in S2 (U44 report, section 5; the other scenarios are in Supplementary File 2, A13.3)*

| Cohort | Scenario | Difference in indeterminate proportion (all eligible cases) | Difference in not-flagged-regardless proportion (reference-flagged cases) | Difference in flagged proportion (reference-unflagged cases) | Difference in error rate among determinate classifications |
| --- | --- | --- | --- | --- | --- |
| Confirmation cohort | **S2 transplanted cuff recording times (primary scenario)** | -12.45 (-13.63 to -11.29) | +1.97 (+1.32 to +2.70) | +1.10 (+0.79 to +1.45) | +1.09 |
| Discovery cohort | **S2 transplanted cuff recording times (primary scenario)** | -12.80 (-14.36 to -11.20) | +1.05 (+0.50 to +1.74) | +1.06 (+0.68 to +1.47) | +0.68 |
| VitalDB | **S2 transplanted cuff recording times (primary scenario)** | -14.71 (-15.71 to -13.71) | +2.81 (+2.09 to +3.61) | +1.35 (+1.08 to +1.62) | +1.40 |

*Primary measure: in S2 with 5-minute carry-forward, the proportion of masked replicates of reference-flagged records classified as not flagged regardless. 95% CIs from 2,000 bootstrap resamples of patients; the Monte Carlo standard error (MCSE, percentage points) is reported separately. M3: 15-minute minus 5-minute limit (percentage points), paired using the same masks and computed within each bootstrap resample. By construction, the difference in the indeterminate proportion cannot be positive, and the differences in the not-flagged-regardless and flagged proportions cannot be negative; the difference in the error rate among determinate classifications has no such guarantee and is given without an interval.*

**Table S11.8c. All scenarios with 5- and 15-minute carry-forward: determinability, misclassification and coverage (U44 report, section 4)**

#### **Confirmation cohort** (298 eligible reference cases, 127 reference-flagged; R = 79)

| Scenario | Carry-forward limit | Determinate | Indeterminate | Reference-flagged → not flagged regardless (MCSE) | Reference-unflagged → flagged | Error rate among determinate classifications | Replicates with Href outside H to H + U |
|---|---|---|---|---|---|---|---|
| S0 no masking | 5 min | 100.0% (—†) | 0.0% (—†) | 0.00% (—†) (—) | 0.00% (—†) | 0.00% (—†) | 0.00% (—†) |
| S0 no masking | 15 min | 100.0% (—†) | 0.0% (—†) | 0.00% (—†) (—) | 0.00% (—†) | 0.00% (—†) | 0.00% (—†) |
| S1 regular sampling, every 3 minutes | 5 min | 97.7% (96.5–98.7) | 2.3% (1.3–3.5) | 2.10% (0.84–3.52) (—) | 2.92% (1.59–4.53) | 2.63% (1.71–3.79) | 67.34% (63.20–71.03) |
| S1 regular sampling, every 3 minutes | 15 min | 97.7% (96.5–98.7) | 2.3% (1.3–3.5) | 2.10% (0.84–3.52) (—) | 2.92% (1.59–4.53) | 2.63% (1.71–3.79) | 67.34% (63.20–71.03) |
| S1 regular sampling, every 5 minutes | 5 min | 93.6% (92.1–95.1) | 6.4% (4.9–7.9) | 4.88% (3.18–6.81) (—) | 3.86% (2.49–5.51) | 4.59% (3.42–5.88) | 66.78% (62.82–70.54) |
| S1 regular sampling, every 5 minutes | 15 min | 93.6% (92.1–95.1) | 6.4% (4.9–7.9) | 4.88% (3.18–6.81) (—) | 3.86% (2.49–5.51) | 4.59% (3.42–5.88) | 66.78% (62.82–70.54) |
| **S2 transplanted cuff recording times (primary scenario)** | 5 min | 79.8% (77.9–81.6) | 20.2% (18.4–22.1) | 1.26% (0.75–1.84) (0.11) | 4.29% (2.93–5.99) | 3.76% (2.70–5.06) | 45.21% (42.73–47.48) |
| **S2 transplanted cuff recording times (primary scenario)** | 15 min | 92.2% (91.3–93.1) | 7.8% (6.9–8.7) | 3.23% (2.17–4.38) (0.17) | 5.39% (3.85–7.30) | 4.84% (3.77–6.19) | 62.52% (59.25–65.49) |
| S2 shifted (sensitivity analysis) | 5 min | 78.4% (76.4–80.2) | 21.6% (19.8–23.6) | 1.28% (0.79–1.81) (0.11) | 4.30% (2.99–5.93) | 3.84% (2.78–5.11) | 44.88% (42.50–47.13) |
| S2 shifted (sensitivity analysis) | 15 min | 92.1% (91.2–93.0) | 7.9% (7.0–8.8) | 3.61% (2.44–4.96) (0.17) | 5.55% (4.08–7.42) | 5.13% (4.01–6.47) | 62.30% (59.06–65.18) |
| S2b pressure-dependent sampling | 5 min | 72.0% (69.7–74.2) | 28.0% (25.8–30.3) | 1.15% (0.73–1.57) (0.10) | 3.10% (2.13–4.26) | 3.15% (2.29–4.11) | 36.12% (34.23–37.89) |
| S2b pressure-dependent sampling | 15 min | 88.3% (87.2–89.2) | 11.7% (10.8–12.8) | 4.49% (3.15–5.95) (0.19) | 4.05% (2.95–5.36) | 4.80% (3.81–5.94) | 57.20% (54.18–59.87) |
| S2c count-matched control for S2b | 5 min | 87.3% (86.1–88.5) | 12.7% (11.5–13.9) | 2.45% (1.43–3.63) (0.14) | 4.03% (2.81–5.35) | 3.84% (2.88–4.93) | 56.15% (52.83–59.12) |
| S2c count-matched control for S2b | 15 min | 94.1% (93.2–95.0) | 5.9% (5.0–6.8) | 3.06% (1.87–4.41) (0.16) | 4.73% (3.40–6.17) | 4.27% (3.25–5.44) | 60.99% (57.45–64.26) |
| S3 single gap, G = 5 | 5 min | 98.6% (97.3–99.6) | 1.4% (0.4–2.7) | 0.12% (0.04–0.21) (0.03) | 0.43% (0.22–0.73) | 0.30% (0.17–0.48) | 7.93% (6.94–8.93) |
| S3 single gap, G = 5 | 15 min | 100.0% (100.0–100.0) | 0.0% (0.0–0.0) | 0.22% (0.08–0.38) (0.05) | 0.62% (0.36–0.99) | 0.45% (0.28–0.67) | 12.98% (11.52–14.41) |
| S3 single gap, G = 10 | 5 min | 88.1% (84.5–91.2) | 11.9% (8.8–15.5) | 0.00% (—†) (0.00) | 0.38% (0.20–0.64) | 0.25% (0.13–0.43) | 3.94% (3.43–4.45) |
| S3 single gap, G = 10 | 15 min | 99.9% (99.9–100.0) | 0.1% (0.0–0.1) | 0.85% (0.39–1.35) (0.09) | 1.26% (0.91–1.67) | 1.08% (0.80–1.42) | 19.45% (17.37–21.51) |
| S3 single gap, G = 20 | 5 min | 42.0% (36.4–47.9) | 58.0% (52.1–63.6) | 0.00% (—†) (0.00) | 0.33% (0.17–0.54) | 0.45% (0.24–0.76) | 2.66% (2.37–2.97) |
| S3 single gap, G = 20 | 15 min | 88.7% (85.4–91.6) | 11.3% (8.4–14.6) | 0.15% (0.03–0.30) (0.04) | 2.03% (1.65–2.48) | 1.38% (1.09–1.75) | 7.96% (6.84–9.11) |

#### **Discovery cohort** (178 eligible reference cases, 88 reference-flagged; R = 114)

| Scenario | Carry-forward limit | Determinate | Indeterminate | Reference-flagged → not flagged regardless (MCSE) | Reference-unflagged → flagged | Error rate among determinate classifications | Replicates with Href outside H to H + U |
|---|---|---|---|---|---|---|---|
| S0 no masking | 5 min | 100.0% (—†) | 0.0% (—†) | 0.00% (—†) (—) | 0.00% (—†) | 0.00% (—†) | 0.00% (—†) |

| Scenario | Carry-forward limit | Determinate | Indeterminate | Reference-flagged → not flagged regardless (MCSE) | Reference-unflagged → flagged | Error rate among determinate classifications | Replicates with Href outside H to H + U |
|---|---|---|---|---|---|---|---|
| S0 no masking | 15 min | 100.0% (—†) | 0.0% (—†) | 0.00% (—†) (—) | 0.00% (—†) | 0.00% (—†) | 0.00% (—†) |
| S1 regular sampling, every 3 minutes | 5 min | 97.9% (96.6–99.1) | 2.1% (0.9–3.4) | 1.14% (0.00–3.12) (—) | 3.70% (1.52–6.06) | 2.49% (1.13–4.02) | 72.66% (67.98–77.15) |
| S1 regular sampling, every 3 minutes | 15 min | 97.9% (96.6–99.1) | 2.1% (0.9–3.4) | 1.14% (0.00–3.12) (—) | 3.70% (1.52–6.06) | 2.49% (1.13–4.02) | 72.66% (67.98–77.15) |
| S1 regular sampling, every 5 minutes | 5 min | 95.6% (94.0–97.2) | 4.4% (2.8–6.0) | 2.73% (0.93–5.00) (—) | 4.89% (2.76–7.17) | 4.00% (2.46–5.57) | 73.15% (68.54–77.42) |
| S1 regular sampling, every 5 minutes | 15 min | 95.6% (94.0–97.2) | 4.4% (2.8–6.0) | 2.73% (0.93–5.00) (—) | 4.89% (2.76–7.17) | 4.00% (2.46–5.57) | 73.15% (68.54–77.42) |
| **S2 transplanted cuff recording times (primary scenario)** | 5 min | 80.5% (78.2–82.9) | 19.5% (17.1–21.8) | 0.81% (0.08–1.92) (0.08) | 4.40% (2.68–6.25) | 3.26% (1.95–4.73) | 49.29% (46.40–51.80) |
| **S2 transplanted cuff recording times (primary scenario)** | 15 min | 93.3% (92.3–94.3) | 6.7% (5.7–7.7) | 1.85% (0.60–3.55) (0.11) | 5.46% (3.48–7.54) | 3.94% (2.56–5.43) | 67.68% (64.09–70.76) |
| S2 shifted (sensitivity analysis) | 5 min | 79.5% (77.1–81.9) | 20.5% (18.1–22.9) | 0.72% (0.13–1.57) (0.08) | 4.39% (2.53–6.31) | 3.24% (1.93–4.67) | 48.55% (45.89–50.98) |
| S2 shifted (sensitivity analysis) | 15 min | 92.8% (91.9–93.7) | 7.2% (6.3–8.1) | 1.87% (0.67–3.45) (0.12) | 5.28% (3.20–7.39) | 3.88% (2.51–5.31) | 66.62% (63.09–69.67) |
| S2b pressure-dependent sampling | 5 min | 74.1% (70.9–77.2) | 25.9% (22.8–29.1) | 0.92% (0.28–1.77) (0.09) | 2.10% (1.15–3.14) | 2.04% (1.19–2.97) | 39.09% (37.05–41.03) |
| S2b pressure-dependent sampling | 15 min | 89.1% (87.9–90.4) | 10.9% (9.6–12.1) | 2.75% (1.29–4.57) (0.14) | 3.12% (1.94–4.39) | 3.29% (2.13–4.55) | 62.05% (58.74–64.99) |
| S2c count-matched control for S2b | 5 min | 88.9% (87.6–90.3) | 11.1% (9.7–12.4) | 1.40% (0.47–2.64) (0.11) | 3.62% (1.82–5.61) | 2.83% (1.58–4.11) | 61.07% (57.43–64.36) |
| S2c count-matched control for S2b | 15 min | 95.2% (94.2–96.2) | 4.8% (3.8–5.8) | 1.74% (0.66–3.17) (0.12) | 4.29% (2.34–6.41) | 3.18% (1.89–4.53) | 67.52% (63.51–71.25) |
| S3 single gap, G = 5 | 5 min | 98.8% (97.3–99.9) | 1.2% (0.1–2.7) | 0.05% (0.00–0.15) (0.02) | 0.22% (0.07–0.41) | 0.14% (0.05–0.24) | 9.93% (8.49–11.37) |
| S3 single gap, G = 5 | 15 min | 100.0% (100.0–100.0) | 0.0% (0.0–0.0) | 0.23% (0.00–0.62) (0.05) | 0.32% (0.10–0.57) | 0.28% (0.09–0.50) | 15.19% (13.27–17.19) |
| S3 single gap, G = 10 | 5 min | 91.4% (87.5–94.9) | 8.6% (5.1–12.5) | 0.00% (—†) (0.00) | 0.27% (0.07–0.51) | 0.15% (0.04–0.29) | 5.03% (4.34–5.72) |
| S3 single gap, G = 10 | 15 min | 99.9% (99.9–100.0) | 0.1% (0.0–0.1) | 0.58% (0.04–1.56) (0.07) | 1.35% (0.90–1.83) | 0.97% (0.56–1.47) | 22.89% (20.11–25.70) |
| S3 single gap, G = 20 | 5 min | 48.8% (41.8–56.2) | 51.2% (43.8–58.2) | 0.00% (—†) (0.00) | 0.18% (0.05–0.31) | 0.18% (0.05–0.35) | 2.89% (2.49–3.31) |
| S3 single gap, G = 20 | 15 min | 91.6% (87.9–95.0) | 8.4% (5.0–12.1) | 0.00% (—†) (0.00) | 1.79% (1.35–2.29) | 0.99% (0.70–1.33) | 10.92% (8.97–12.94) |

**VitalDB** (608 eligible reference cases, 225 reference-flagged; R = 45)

| Scenario | Carry-forward limit | Determinate | Indeterminate | Reference-flagged → not flagged regardless (MCSE) | Reference-unflagged → flagged | Error rate among determinate classifications | Replicates with Href outside H to H + U |
|---|---|---|---|---|---|---|---|
| S0 no masking | 5 min | 100.0% (—†) | 0.0% (—†) | 0.00% (—†) (—) | 0.00% (—†) | 0.00% (—†) | 0.00% (—†) |
| S0 no masking | 15 min | 100.0% (—†) | 0.0% (—†) | 0.00% (—†) (—) | 0.00% (—†) | 0.00% (—†) | 0.00% (—†) |
| S1 regular sampling, every 3 minutes | 5 min | 96.2% (95.2–97.1) | 3.8% (2.9–4.8) | 3.70% (2.39–5.26) (—) | 2.26% (1.42–3.21) | 2.91% (2.14–3.78) | 62.72% (60.03–65.30) |
| S1 regular sampling, | 15 min | 96.2% (95.2–97.1) | 3.8% (2.9–4.8) | 3.70% (2.39–5.26) (—) | 2.26% (1.42–3.21) | 2.91% (2.14–3.78) | 62.72% (60.03–65.30) |

| Scenario | Carry-forward limit | Determinate | Indeterminate | Reference-flagged → not flagged regardless (MCSE) | Reference-unflagged → flagged | Error rate among determinate classifications | Replicates with Href outside H to H + U |
|---|---|---|---|---|---|---|---|
| every 3 minutes | | | | | | | |
| S1 regular sampling, every 5 minutes | 5 min | 91.5% (90.2–92.7) | 8.5% (7.3–9.8) | 5.24% (3.80–6.79) (—) | 2.77% (1.97–3.64) | 4.03% (3.23–4.95) | 65.56% (63.06–67.83) |
| S1 regular sampling, every 5 minutes | 15 min | 91.5% (90.2–92.7) | 8.5% (7.3–9.8) | 5.24% (3.80–6.79) (—) | 2.77% (1.97–3.64) | 4.03% (3.23–4.95) | 65.56% (63.06–67.83) |
| **S2 transplanted cuff recording times (primary scenario)** | 5 min | 78.5% (77.1–79.8) | 21.5% (20.2–22.9) | 1.95% (1.32–2.64) (0.13) | 3.85% (2.97–4.76) | 4.01% (3.20–4.88) | 47.92% (46.60–49.33) |
| **S2 transplanted cuff recording times (primary scenario)** | 15 min | 93.2% (92.6–93.8) | 6.8% (6.3–7.4) | 4.76% (3.47–6.14) (0.19) | 5.19% (4.17–6.23) | 5.40% (4.53–6.34) | 65.26% (63.42–67.12) |
| S2 shifted (sensitivity analysis) | 5 min | 77.6% (76.3–79.0) | 22.4% (21.0–23.7) | 1.72% (1.17–2.33) (0.12) | 3.81% (2.92–4.79) | 3.91% (3.13–4.80) | 46.58% (45.26–47.93) |
| S2 shifted (sensitivity analysis) | 15 min | 92.8% (92.2–93.4) | 7.2% (6.6–7.8) | 4.28% (3.08–5.63) (0.18) | 5.14% (4.11–6.21) | 5.20% (4.36–6.11) | 63.88% (62.03–65.68) |
| S2b pressure-dependent sampling | 5 min | 71.9% (70.5–73.3) | 28.1% (26.7–29.5) | 2.05% (1.50–2.65) (0.14) | 3.35% (2.60–4.18) | 4.00% (3.23–4.81) | 41.85% (40.56–43.10) |
| S2b pressure-dependent sampling | 15 min | 89.4% (88.7–90.0) | 10.6% (10.0–11.3) | 5.71% (4.37–7.17) (0.21) | 4.70% (3.84–5.61) | 5.68% (4.86–6.58) | 61.13% (59.32–62.87) |
| S2c count-matched control for S2b | 5 min | 88.4% (87.6–89.2) | 11.6% (10.8–12.4) | 3.95% (2.78–5.21) (0.18) | 3.12% (2.32–3.91) | 3.87% (3.14–4.64) | 56.94% (55.05–58.91) |
| S2c count-matched control for S2b | 15 min | 94.9% (94.3–95.6) | 5.1% (4.4–5.7) | 4.73% (3.37–6.14) (0.19) | 3.84% (2.96–4.71) | 4.39% (3.62–5.21) | 61.57% (59.55–63.62) |
| S3 single gap, G = 5 | 5 min | 98.2% (97.3–98.9) | 1.8% (1.1–2.7) | 0.73% (0.44–1.10) (0.08) | 0.65% (0.44–0.89) | 0.69% (0.51–0.89) | 9.18% (8.42–9.95) |
| S3 single gap, G = 5 | 15 min | 99.9% (99.9–100.0) | 0.1% (0.0–0.1) | 1.10% (0.71–1.59) (0.10) | 0.90% (0.64–1.20) | 0.97% (0.75–1.23) | 12.53% (11.58–13.52) |
| S3 single gap, G = 10 | 5 min | 84.5% (82.0–87.1) | 15.5% (12.9–18.0) | 0.06% (0.00–0.14) (0.02) | 0.44% (0.29–0.60) | 0.35% (0.24–0.49) | 5.13% (4.67–5.56) |
| S3 single gap, G = 10 | 15 min | 99.9% (99.8–99.9) | 0.1% (0.1–0.2) | 2.09% (1.43–2.86) (0.13) | 2.07% (1.73–2.41) | 2.08% (1.75–2.43) | 19.05% (17.67–20.45) |
| S3 single gap, G = 20 | 5 min | 34.9% (31.3–38.5) | 65.1% (61.5–68.7) | 0.00% (—†) (0.00) | 0.35% (0.22–0.51) | 0.64% (0.38–0.96) | 3.31% (3.03–3.60) |
| S3 single gap, G = 20 | 15 min | 85.7% (83.4–88.0) | 14.3% (12.0–16.6) | 0.95% (0.64–1.31) (0.09) | 2.72% (2.37–3.08) | 2.41% (2.09–2.77) | 10.90% (9.83–12.07) |

*Denominators are fixed: all eligible reference cases for determinate, indeterminate and coverage proportions; reference-flagged cases for "reference-flagged → not flagged regardless"; reference-unflagged cases for "reference-unflagged → flagged". Error rate among determinate classifications: the sum over cases of the proportion of wrong definite classifications divided by the sum of the proportions of definite classifications, so the denominator is the masked replicates with a definite classification. Table S11.8e gives the proportion of wrong definite classifications with all eligible reference cases as denominator. Proportions are averaged within each case over its masked replicates and then across cases; 95% CIs from 2,000 bootstrap resamples of patients. †, all 2,000 bootstrap values were identical (for example, no such event was observed); the estimate and denominator are given instead of an interval. MCSE is not applicable to S0 (one replicate) and S1 (all starting offsets enumerated); it is reported for scenarios with random masks.*

#### Table S11.8d. All scenarios: H − Href, carried-forward minutes and retained readings (U44 report, section 4)

**Confirmation cohort** (298 eligible reference cases, 127 reference-flagged; R = 79)

| Scenario | Carry-forward limit | H − Href: median (IQR), min | \|H − Href\|: median (IQR) | Carried-forward minutes (mean per case) | Retained readings (mean per case) |
| --- | --- | --- | --- | --- | --- |
| S0 no masking | 5 min | 0.00 (0.00–0.00) | 0.00 (0.00–0.00) | 1.6 | 382.6 |
| S0 no masking | 15 min | 0.00 (0.00–0.00) | 0.00 (0.00–0.00) | 1.6 | 382.6 |
| S1 regular sampling, every 3 minutes | 5 min | 0.00 (0.00–0.00) | 2.67 (1.33–4.00) | 255.1 | 128.1 |
| S1 regular sampling, every 3 minutes | 15 min | 0.00 (0.00–0.00) | 2.67 (1.33–4.00) | 255.1 | 128.1 |
| S1 regular sampling, every 5 minutes | 5 min | 0.00 (0.00–0.00) | 3.60 (1.60–6.80) | 305.4 | 76.8 |
| S1 regular sampling, every 5 minutes | 15 min | 0.00 (0.00–0.00) | 3.60 (1.60–6.80) | 305.4 | 76.8 |
| **S2 transplanted cuff recording times (primary scenario)** | 5 min | -0.60 (-2.50–-0.00) | 3.65 (1.65–6.81) | 258.5 | 91.9 |
| **S2 transplanted cuff recording times (primary scenario)** | 15 min | -0.18 (-0.96–0.12) | 3.72 (1.79–6.31) | 277.8 | 91.9 |
| S2 shifted (sensitivity analysis) | 5 min | -0.66 (-2.67–0.00) | 3.70 (1.63–7.04) | 258.6 | 91.2 |
| S2 shifted (sensitivity analysis) | 15 min | -0.20 (-1.13–0.11) | 3.81 (1.81–6.49) | 278.3 | 91.2 |
| S2b pressure-dependent sampling | 5 min | -1.83 (-5.44–-0.44) | 3.53 (1.65–7.79) | 254.4 | 91.7 |
| S2b pressure-dependent sampling | 15 min | -1.27 (-3.98–-0.29) | 3.75 (1.78–7.34) | 276.4 | 91.7 |
| S2c count-matched control for S2b | 5 min | -0.54 (-1.94–0.00) | 3.28 (1.68–6.11) | 265.4 | 91.7 |
| S2c count-matched control for S2b | 15 min | -0.09 (-0.85–0.19) | 3.30 (1.75–5.65) | 285.3 | 91.7 |
| S3 single gap, G = 5 | 5 min | -0.01 (-0.09–0.01) | 0.20 (0.05–0.43) | 5.6 | 377.6 |
| S3 single gap, G = 5 | 15 min | 0.00 (-0.04–0.06) | 0.22 (0.05–0.48) | 6.6 | 377.6 |
| S3 single gap, G = 10 | 5 min | -0.16 (-0.52–-0.03) | 0.32 (0.08–0.75) | 5.6 | 372.6 |
| S3 single gap, G = 10 | 15 min | 0.00 (-0.09–0.13) | 0.51 (0.10–1.09) | 11.6 | 372.6 |
| S3 single gap, G = 20 | 5 min | -0.45 (-1.22–-0.05) | 0.59 (0.14–1.47) | 5.5 | 362.7 |
| S3 single gap, G = 20 | 15 min | -0.09 (-0.48–0.00) | 0.84 (0.21–1.96) | 15.5 | 362.7 |

**Discovery cohort** (178 eligible reference cases, 88 reference-flagged; R = 114)

| Scenario | Carry-forward limit | H − Href: median (IQR), min | \|H − Href\|: median (IQR) | Carried-forward minutes (mean per case) | Retained readings (mean per case) |
| --- | --- | --- | --- | --- | --- |
| S0 no masking | 5 min | 0.00 (0.00–0.00) | 0.00 (0.00–0.00) | 1.9 | 434.8 |
| S0 no masking | 15 min | 0.00 (0.00–0.00) | 0.00 (0.00–0.00) | 1.9 | 434.8 |
| S1 regular sampling, every 3 minutes | 5 min | 0.00 (0.00–0.00) | 2.67 (1.33–4.67) | 290.1 | 145.6 |
| S1 regular sampling, every 3 minutes | 15 min | 0.00 (0.00–0.00) | 2.67 (1.33–4.67) | 290.1 | 145.6 |
| S1 regular sampling, every 5 minutes | 5 min | 0.00 (0.00–0.00) | 4.40 (2.40–7.60) | 347.4 | 87.3 |
| S1 regular sampling, every 5 minutes | 15 min | 0.00 (0.00–0.00) | 4.40 (2.40–7.60) | 347.4 | 87.3 |
| **S2 transplanted cuff recording times (primary scenario)** | 5 min | -0.86 (-4.98–-0.20) | 4.43 (2.33–10.11) | 291.2 | 102.1 |
| **S2 transplanted cuff recording times (primary scenario)** | 15 min | -0.32 (-2.03–0.13) | 4.48 (2.41–8.23) | 315.4 | 102.1 |
| S2 shifted (sensitivity analysis) | 5 min | -1.11 (-4.94–-0.19) | 4.42 (2.43–10.19) | 291.4 | 101.0 |
| S2 shifted (sensitivity analysis) | 15 min | -0.43 (-2.41–0.00) | 4.54 (2.50–8.56) | 316.0 | 101.0 |
| S2b pressure-dependent sampling | 5 min | -2.64 (-9.27–-0.85) | 4.54 (2.43–11.31) | 286.7 | 102.4 |
| S2b pressure-dependent sampling | 15 min | -2.13 (-6.75–-0.64) | 4.62 (2.56–10.12) | 313.4 | 102.4 |
| S2c count-matched control for S2b | 5 min | -1.09 (-3.99–-0.13) | 4.12 (2.25–8.81) | 299.2 | 102.4 |
| S2c count-matched control for S2b | 15 min | -0.26 (-1.13–0.06) | 4.02 (2.45–6.87) | 325.6 | 102.4 |
| S3 single gap, G = 5 | 5 min | -0.04 (-0.14–0.01) | 0.25 (0.11–0.52) | 5.9 | 429.8 |
| S3 single gap, G = 5 | 15 min | 0.00 (-0.05–0.04) | 0.29 (0.11–0.58) | 6.9 | 429.8 |
| S3 single gap, G = 10 | 5 min | -0.21 (-0.59–-0.05) | 0.44 (0.18–0.93) | 5.8 | 424.8 |
| S3 single gap, G = 10 | 15 min | 0.04 (-0.04–0.17) | 0.66 (0.27–1.31) | 11.8 | 424.8 |
| S3 single gap, G = 20 | 5 min | -0.64 (-1.79–-0.20) | 0.82 (0.27–1.93) | 5.8 | 414.9 |
| S3 single gap, G = 20 | 15 min | -0.21 (-0.64–0.00) | 1.10 (0.40–2.36) | 15.8 | 414.9 |

**VitalDB** (608 eligible reference cases, 225 reference-flagged; R = 45)

| Scenario | Carry-forward limit | $H - Href$: median (IQR), min | $\lvert H - Href \rvert$: median (IQR) | Carried-forward minutes (mean per case) | Retained readings (mean per case) |
| --- | --- | --- | --- | --- | --- |
| S0 no masking | 5 min | 0.00 (0.00–0.00) | 0.00 (0.00–0.00) | 0.1 | 248.0 |
| S0 no masking | 15 min | 0.00 (0.00–0.00) | 0.00 (0.00–0.00) | 0.1 | 248.0 |
| S1 regular sampling, every 3 minutes | 5 min | 0.00 (0.00–0.00) | 1.33 (1.33–2.67) | 164.4 | 82.7 |
| S1 regular sampling, every 3 minutes | 15 min | 0.00 (0.00–0.00) | 1.33 (1.33–2.67) | 164.4 | 82.7 |
| S1 regular sampling, every 5 minutes | 5 min | 0.00 (0.00–0.00) | 3.20 (2.00–4.40) | 196.5 | 49.6 |
| S1 regular sampling, every 5 minutes | 15 min | 0.00 (0.00–0.00) | 3.20 (2.00–4.40) | 196.5 | 49.6 |
| **S2 transplanted cuff recording times (primary scenario)** | 5 min | -0.40 (-1.16–0.00) | 2.69 (1.82–3.98) | 168.6 | 65.2 |
| **S2 transplanted cuff recording times (primary scenario)** | 15 min | -0.02 (-0.58–0.42) | 2.87 (1.96–4.01) | 178.1 | 65.2 |
| S2 shifted (sensitivity analysis) | 5 min | -0.42 (-1.16–0.00) | 2.69 (1.82–4.03) | 168.5 | 65.0 |
| S2 shifted (sensitivity analysis) | 15 min | -0.04 (-0.53–0.32) | 2.82 (1.91–4.07) | 178.2 | 65.0 |
| S2b pressure-dependent sampling | 5 min | -1.07 (-2.37–-0.38) | 2.96 (1.91–4.52) | 165.2 | 64.9 |
| S2b pressure-dependent sampling | 15 min | -0.72 (-1.62–-0.11) | 3.16 (2.06–4.64) | 176.9 | 64.9 |
| S2c count-matched control for S2b | 5 min | -0.62 (-1.29–0.00) | 2.51 (1.71–3.62) | 173.6 | 64.9 |
| S2c count-matched control for S2b | 15 min | -0.24 (-0.96–0.22) | 2.48 (1.76–3.44) | 180.9 | 64.9 |
| S3 single gap, G = 5 | 5 min | -0.02 (-0.11–0.04) | 0.22 (0.09–0.44) | 4.1 | 243.0 |
| S3 single gap, G = 5 | 15 min | 0.00 (-0.07–0.11) | 0.24 (0.09–0.49) | 5.1 | 243.0 |
| S3 single gap, G = 10 | 5 min | -0.20 (-0.56–-0.02) | 0.38 (0.13–0.82) | 4.1 | 238.0 |
| S3 single gap, G = 10 | 15 min | 0.00 (-0.13–0.22) | 0.62 (0.22–1.22) | 10.1 | 238.0 |
| S3 single gap, G = 20 | 5 min | -0.57 (-1.49–-0.09) | 0.70 (0.20–1.71) | 4.1 | 228.0 |
| S3 single gap, G = 20 | 15 min | -0.11 (-0.54–0.07) | 1.08 (0.39–2.29) | 14.1 | 228.0 |

*$H - Href$, $\lvert H - Href \rvert$, carried-forward minutes and retained readings are first averaged over each case's masked replicates. Across cases, $H - Href$ and $\lvert H - Href \rvert$ are reported as medians (IQR), and carried-forward minutes and retained readings as means.*

*Retained readings are counted in the monitoring period, from its start up to but not including its end.*

#### Table S11.8e. Panel A: S2 under six carry-forward limits (same masks, paired; U44 report, section 6)

| Cohort | Carry-forward limit | Determinate | Wrong definite classifications (denominator: all reference cases) | Error rate among determinate classifications | Reference-flagged → not flagged regardless | Reference-unflagged → flagged | Replicates with Href outside H to H + U |
| --- | --- | --- | --- | --- | --- | --- | --- |
| Confirmation cohort | 1 min (program check) | 9.7% (7.1–12.3) | 0.00% (—†) | 0.00% (—†) | 0.00% (—†) | 0.00% (—†) | 0.00% (—†) |
| Confirmation cohort | 2 min | 25.7% (21.6–29.8) | 0.11% (0.00–0.28) | 0.41% (0.02–1.15) | 0.00% (—†) | 0.19% (0.01–0.50) | 4.04% (3.13–4.94) |
| Confirmation cohort | 3 min | 38.4% (34.1–42.5) | 0.81% (0.42–1.29) | 2.11% (1.08–3.43) | 0.01% (0.00–0.03) | 1.41% (0.73–2.22) | 13.62% (12.42–14.90) |
| Confirmation cohort | 5 min | 79.8% (77.9–81.6) | 3.00% (2.17–4.01) | 3.76% (2.70–5.06) | 1.26% (0.75–1.84) | 4.29% (2.93–5.99) | 45.21% (42.73–47.48) |
| Confirmation cohort | 10 min | 90.9% (89.9–91.9) | 4.29% (3.35–5.48) | 4.72% (3.65–6.07) | 3.08% (2.06–4.20) | 5.20% (3.70–7.08) | 60.25% (57.11–63.09) |
| Confirmation cohort | 15 min | 92.2% (91.3–93.1) | 4.47% (3.51–5.67) | 4.84% (3.77–6.19) | 3.23% (2.17–4.38) | 5.39% (3.85–7.30) | 62.52% (59.25–65.49) |
| Discovery cohort | 1 min (program check) | 18.5% (13.9–23.3) | 0.00% (—†) | 0.00% (—†) | 0.00% (—†) | 0.00% (—†) | 0.00% (—†) |
| Discovery cohort | 2 min | 35.6% (29.7–41.5) | 0.03% (0.00–0.07) | 0.08% (0.00–0.22) | 0.00% (—†) | 0.06% (0.00–0.15) | 3.16% (2.16–4.28) |
| Discovery cohort | 3 min | 44.9% (38.8–50.7) | 0.52% (0.23–0.83) | 1.15% (0.48–1.95) | 0.01% (0.00–0.03) | 1.01% (0.44–1.64) | 12.14% (10.57–13.67) |
| Discovery cohort | 5 min | 80.5% (78.2–82.9) | 2.62% (1.58–3.74) | 3.26% (1.95–4.73) | 0.81% (0.08–1.92) | 4.40% (2.68–6.25) | 49.29% (46.40–51.80) |
| Discovery cohort | 10 min | 92.0% (90.9–93.2) | 3.52% (2.28–4.85) | 3.83% (2.46–5.29) | 1.80% (0.58–3.44) | 5.20% (3.28–7.23) | 65.39% (61.87–68.33) |
| Discovery cohort | 15 min | 93.3% (92.3–94.3) | 3.68% (2.39–5.02) | 3.94% (2.56–5.43) | 1.85% (0.60–3.55) | 5.46% (3.48–7.54) | 67.68% (64.09–70.76) |
| VitalDB | 1 min (program check) | 6.4% (4.9–8.1) | 0.00% (—†) | 0.00% (—†) | 0.00% (—†) | 0.00% (—†) | 0.00% (—†) |
| VitalDB | 2 min | 19.6% (16.9–22.4) | 0.02% (0.00–0.04) | 0.09% (0.02–0.21) | 0.00% (—†) | 0.03% (0.01–0.06) | 3.49% (2.84–4.19) |
| VitalDB | 3 min | 33.2% (30.3–36.2) | 0.62% (0.41–0.87) | 1.87% (1.22–2.69) | 0.04% (0.01–0.08) | 0.96% (0.63–1.36) | 16.85% (15.75–18.00) |
| VitalDB | 5 min | 78.5% (77.1–79.8) | 3.14% (2.54–3.78) | 4.01% (3.20–4.88) | 1.95% (1.32–2.64) | 3.85% (2.97–4.76) | 47.92% (46.60–49.33) |
| VitalDB | 10 min | 91.5% (90.8–92.1) | 4.68% (3.92–5.48) | 5.12% (4.29–6.03) | 4.25% (3.08–5.53) | 4.94% (3.95–5.96) | 62.87% (61.07–64.67) |
| VitalDB | 15 min | 93.2% (92.6–93.8) | 5.03% (4.25–5.88) | 5.40% (4.53–6.34) | 4.76% (3.47–6.14) | 5.19% (4.17–6.23) | 65.26% (63.42–67.12) |

*The proportion of wrong definite classifications has all reference cases as denominator; the error rate among determinate classifications is given separately. With a 1-minute limit no definite classification can be wrong, by construction; this is a program check, not a finding. Panel A and Panel B (Supplementary File 2, A13) differ in population and reference and are not combined into one relation.*

#### Table S11.8f. S4, the constrained worst-case single gap (reference-flagged cases, 5-minute carry-forward), and S2, S2b and S2c side by side (U44 report, sections 8 and 9)

*S4 (U44 report, section 8)*

| Cohort | Reference-flagged cases | Flipped within 30 minutes | Proportion not flipped within 30 minutes | Shortest flipping gap G: minimum, P25, median, P75, maximum (flipped cases), min |
| --- | --- | --- | --- | --- |
| Confirmation cohort | 127 | 9 | 92.9% (88.6–96.9) | 1, 2, 3, 3, 4 |
| Discovery cohort | 88 | 3 | 96.6% (92.3–100.0) | 1, 1, 1, 2, 3 |
| VitalDB | 225 | 47 | 79.1% (73.5–84.3) | 1, 1, 2, 3, 4 |

*Distribution of the shortest flipping gap (cases)*

| Cohort | G (min): cases |
| --- | --- |
| Confirmation cohort | 1: 1; 2: 3; 3: 3; 4: 2 |
| Discovery cohort | 1: 2; 3: 1 |
| VitalDB | 1: 14; 2: 13; 3: 11; 4: 9 |

*S2, S2b and S2c side by side (U44 report, section 9)*

| Cohort | Scenario | Retained readings (mean per case) | Carry-forward limit | Reference-flagged → not flagged regardless | Reference-unflagged → flagged | Indeterminate | Error rate among determinate classifications |
|---|---|---|---|---|---|---|---|
| Confirmation cohort | S2 transplanted cuff recording times (primary scenario) | 91.9 | 5 min | 1.26% (0.75–1.84) | 4.29% (2.93–5.99) | 20.2% (18.4–22.1) | 3.76% (2.70–5.06) |
| Confirmation cohort | S2 transplanted cuff recording times (primary scenario) | 91.9 | 15 min | 3.23% (2.17–4.38) | 5.39% (3.85–7.30) | 7.8% (6.9–8.7) | 4.84% (3.77–6.19) |
| Confirmation cohort | S2b pressure-dependent sampling | 91.7 | 5 min | 1.15% (0.73–1.57) | 3.10% (2.13–4.26) | 28.0% (25.8–30.3) | 3.15% (2.29–4.11) |
| Confirmation cohort | S2b pressure-dependent sampling | 91.7 | 15 min | 4.49% (3.15–5.95) | 4.05% (2.95–5.36) | 11.7% (10.8–12.8) | 4.80% (3.81–5.94) |
| Confirmation cohort | S2c count-matched control for S2b | 91.7 | 5 min | 2.45% (1.43–3.63) | 4.03% (2.81–5.35) | 12.7% (11.5–13.9) | 3.84% (2.88–4.93) |
| Confirmation cohort | S2c count-matched control for S2b | 91.7 | 15 min | 3.06% (1.87–4.41) | 4.73% (3.40–6.17) | 5.9% (5.0–6.8) | 4.27% (3.25–5.44) |
| Discovery cohort | S2 transplanted cuff recording times (primary scenario) | 102.1 | 5 min | 0.81% (0.08–1.92) | 4.40% (2.68–6.25) | 19.5% (17.1–21.8) | 3.26% (1.95–4.73) |
| Discovery cohort | S2 transplanted cuff recording times (primary scenario) | 102.1 | 15 min | 1.85% (0.60–3.55) | 5.46% (3.48–7.54) | 6.7% (5.7–7.7) | 3.94% (2.56–5.43) |
| Discovery cohort | S2b pressure-dependent sampling | 102.4 | 5 min | 0.92% (0.28–1.77) | 2.10% (1.15–3.14) | 25.9% (22.8–29.1) | 2.04% (1.19–2.97) |
| Discovery cohort | S2b pressure-dependent sampling | 102.4 | 15 min | 2.75% (1.29–4.57) | 3.12% (1.94–4.39) | 10.9% (9.6–12.1) | 3.29% (2.13–4.55) |
| Discovery cohort | S2c count-matched control for S2b | 102.4 | 5 min | 1.40% (0.47–2.64) | 3.62% (1.82–5.61) | 11.1% (9.7–12.4) | 2.83% (1.58–4.11) |
| Discovery cohort | S2c count-matched control for S2b | 102.4 | 15 min | 1.74% (0.66–3.17) | 4.29% (2.34–6.41) | 4.8% (3.8–5.8) | 3.18% (1.89–4.53) |
| VitalDB | S2 transplanted cuff recording times (primary scenario) | 65.2 | 5 min | 1.95% (1.32–2.64) | 3.85% (2.97–4.76) | 21.5% (20.2–22.9) | 4.01% (3.20–4.88) |
| VitalDB | S2 transplanted cuff recording times (primary scenario) | 65.2 | 15 min | 4.76% (3.47–6.14) | 5.19% (4.17–6.23) | 6.8% (6.3–7.4) | 5.40% (4.53–6.34) |
| VitalDB | S2b pressure-dependent sampling | 64.9 | 5 min | 2.05% (1.50–2.65) | 3.35% (2.60–4.18) | 28.1% (26.7–29.5) | 4.00% (3.23–4.81) |
| VitalDB | S2b pressure-dependent sampling | 64.9 | 15 min | 5.71% (4.37–7.17) | 4.70% (3.84–5.61) | 10.6% (10.0–11.3) | 5.68% (4.86–6.58) |
| VitalDB | S2c count-matched control for S2b | 64.9 | 5 min | 3.95% (2.78–5.21) | 3.12% (2.32–3.91) | 11.6% (10.8–12.4) | 3.87% (3.14–4.64) |
| VitalDB | S2c count-matched control for S2b | 64.9 | 15 min | 4.73% (3.37–6.14) | 3.84% (2.96–4.71) | 5.1% (4.4–5.7) | 4.39% (3.62–5.21) |

*S4 searched single gaps of 1 to 30 minutes at every start within the monitoring period and recorded the shortest gap that made the case not flagged regardless; it describes this search space, not an incidence. S2b uses the same donor as S2; S2c has the same number of readings as each S2b replicate, evenly spaced over the monitoring period.*

**Table S11.8g. Sensitivity analyses of S2 (U44 report, sections 10.1 to 10.4)**

## *10.1 ≥15*

| Cohort | Reference cases with Href ≥ 15 | 5 min: reference-flagged → not flagged regardless (MCSE) | 5 min: reference-unflagged → flagged | 5 min: indeterminate | M3: difference in indeterminate proportion | M3: difference in not-flagged-regardless proportion |
|---|---|---|---|---|---|---|
| Confirmation cohort | 132 | 1.74% (0.95–2.75) (0.12) | 5.99% (4.39–7.79) | 19.0% (17.3–20.8) | -13.11 (-14.40 to -11.88) | +2.08 (+1.44 to +2.88) |
| Discovery cohort | 90 | 0.93% (0.20–1.86) (0.09) | 5.81% (3.73–7.96) | 18.4% (16.0–20.7) | -13.44 (-15.19 to -11.63) | +1.04 (+0.39 to +1.80) |
| VitalDB | 236 | 1.85% (1.31–2.45) (0.12) | 5.77% (4.61–7.01) | 20.6% (19.3–21.9) | -15.10 (-16.09 to -14.08) | +2.59 (+1.98 to +3.26) |

#### *Transition table (≥15)*

| Cohort | Carry-forward limit | Reference classification | Cases | Flagged | Not flagged regardless | Indeterminate |
|---|---|---|---|---|---|---|
| Confirmation cohort | 5 min | Flagged (≥15) | 132 | 89.92% | 1.74% | 8.34% |
| Confirmation cohort | 5 min | Unflagged | 166 | 5.99% | 66.59% | 27.42% |
| Confirmation cohort | 15 min | Flagged (≥15) | 132 | 93.30% | 3.82% | 2.89% |
| Confirmation cohort | 15 min | Unflagged | 166 | 7.37% | 84.40% | 8.23% |
| Discovery cohort | 5 min | Flagged (≥15) | 90 | 92.72% | 0.93% | 6.35% |
| Discovery cohort | 5 min | Unflagged | 88 | 5.81% | 63.42% | 30.77% |
| Discovery cohort | 15 min | Flagged (≥15) | 90 | 96.18% | 1.97% | 1.85% |
| Discovery cohort | 15 min | Unflagged | 88 | 7.44% | 84.38% | 8.18% |
| VitalDB | 5 min | Flagged (≥15) | 236 | 90.07% | 1.85% | 8.08% |
| VitalDB | 5 min | Unflagged | 372 | 5.77% | 65.68% | 28.55% |
| VitalDB | 15 min | Flagged (≥15) | 236 | 92.13% | 4.44% | 3.43% |
| VitalDB | 15 min | Unflagged | 372 | 7.31% | 85.87% | 6.83% |

#### *10.2 S2 shifted*

| Cohort | 5 min: reference-flagged → not flagged regardless (MCSE) | 5 min: reference-unflagged → flagged | 5 min: indeterminate | M3: difference in indeterminate proportion | M3: difference in not-flagged-regardless proportion |
| --- | --- | --- | --- | --- | --- |
| Confirmation cohort | 1.28% (0.79–1.81) (0.11) | 4.30% (2.99–5.93) | 21.6% (19.8–23.6) | -13.68 (-14.99 to -12.48) | +2.33 (+1.58 to +3.23) |
| Discovery cohort | 0.72% (0.13–1.57) (0.08) | 4.39% (2.53–6.31) | 20.5% (18.1–22.9) | -13.31 (-14.97 to -11.64) | +1.16 (+0.51 to +1.96) |
| VitalDB | 1.72% (1.17–2.33) (0.12) | 3.81% (2.92–4.79) | 22.4% (21.0–23.7) | -15.15 (-16.16 to -14.12) | +2.56 (+1.87 to +3.33) |

##### *10.3 Reference cases with at least 50 candidate donors (R unchanged and masks not redrawn; cases with fewer than 50 candidates removed)*

| Cohort | Cases retained | Of which reference-flagged | 5 min: reference-flagged → not flagged regardless (MCSE) | M3: difference in indeterminate proportion | M3: difference in not-flagged-regardless proportion |
| --- | --- | --- | --- | --- | --- |
| Confirmation cohort | 279 | 115 | 1.32% (0.78–1.94) (0.12) | -12.39 (-13.65 to -11.18) | +1.97 (+1.30 to +2.72) |
| Discovery cohort | 163 | 73 | 0.97% (0.09–2.30) (0.09) | -13.28 (-14.95 to -11.61) | +1.14 (+0.50 to +1.92) |
| VitalDB | 607 | 224 | 1.95% (1.33–2.66) (0.13) | -14.74 (-15.72 to -13.74) | +2.83 (+2.10 to +3.63) |

##### *10.4 Reweighting (1 / probability of eligibility; eligible cases weighted to the arterial-line cases of the cohort)*

| Cohort | Model population: eligible / ineligible (arterial-line cases not in the model) | Knots, min (distinct) | Weights: minimum–maximum | Effective sample size (eligible cases) | Weighted: reference-flagged → not flagged regardless | Weighted M3: difference in indeterminate proportion | Weighted M3: difference in not-flagged-regardless proportion | Resamples with non-distinct knots / without convergence |
|---|---|---|---|---|---|---|---|---|
| Confirmation cohort | 298 / 236 (0) | 1.0, 13.0, 65.1 (yes) | 1.27–3.21 | 288.9 (298) | 1.11% (0.68–1.62) | -12.55 (-13.64 to -11.49) | +1.85 (+1.26 to +2.54) | 0 / 0 |
| Discovery cohort | 178 / 142 (0) | 2.0, 21.0, 88.1 (yes) | 1.14–3.28 | 167.1 (178) | 0.77% (0.07–1.84) | -12.50 (-13.99 to -11.10) | +1.14 (+0.58 to +1.80) | 0 / 0 |
| VitalDB | 608 / 137 (0) | 1.0, 11.0, 46.0 (yes) | 1.00–1.80 | 603.0 (608) | 1.88% (1.32–2.55) | -14.60 (-15.59 to -13.66) | +2.75 (+2.03 to +3.49) | 0 / 0 |

*≥15: the reference and the masked classification both use the ≥15-minute rule of the frozen code; R is still set by the number of cases with Href above 15. Shifted: the donor's time axis shifted by a random number of whole minutes. Candidate donors ≥50: cases with fewer than 50 candidate donors removed, with R and the masks unchanged. Reweighting: eligibility was modeled in arterial-line cases with a defined monitoring period by logistic regression on log monitoring period, log case duration, full-resolution specification classification (three states) and full-resolution minutes below 65 mmHg (restricted cubic spline with knots at the 10th, 50th and 90th percentiles, or log(1 + minutes) if knots were not distinct). Weights (1 / probability of eligibility) were untruncated; for intervals, the model was refitted in each bootstrap resample of all arterial-line patients. Reweighting adjusts only for differences in these variables.*

#### Table S11.8h. S2 by distance of Href from 15 minutes (per case, with CIs; U44 report, section 11.1), and adjacent identical values among MOVER donor cuff readings (section 12)

*Distance of Href from 15 minutes (U44 report, section 11.1)*

| Cohort | ∣Href − 15∣, min | Carry-forward limit | Reference-flagged / unflagged cases | Reference-flagged → not flagged regardless | Reference-unflagged → flagged | Indeterminate |
|---|---|---|---|---|---|---|
| Confirmation cohort | ≤5 | 5 min | 11 / 36 | 8.06% (4.70–11.65) | 19.23% (14.86–24.22) | 42.6% (38.5–46.7) |
| Confirmation cohort | ≤5 | 15 min | 11 / 36 | 17.26% (12.31–22.06) | 22.71% (18.26–28.02) | 18.2% (15.6–20.9) |
| Confirmation cohort | >5 and ≤15 | 5 min | 37 / 135 | 1.78% (0.90–2.84) | 0.31% (0.10–0.64) | 21.0% (19.2–22.8) |
| Confirmation cohort | >5 and ≤15 | 15 min | 37 / 135 | 5.34% (3.37–7.63) | 0.77% (0.40–1.24) | 7.5% (6.7–8.5) |
| Confirmation cohort | >15 | 5 min | 79 / 0 | 0.06% (0.00–0.15) | — | 5.2% (3.9–6.4) |
| Confirmation cohort | >15 | 15 min | 79 / 0 | 0.29% (0.09–0.53) | — | 2.1% (1.3–2.9) |
| Discovery cohort | ≤5 | 5 min | 4 / 15 | 15.13% (0.00–32.46) | 20.00% (14.36–26.72) | 44.9% (39.9–49.9) |
| Discovery cohort | ≤5 | 15 min | 4 / 15 | 26.32% (6.14–50.88) | 23.45% (17.30–30.61) | 17.3% (13.7–21.1) |
| Discovery cohort | >5 and ≤15 | 5 min | 13 / 75 | 0.81% (0.35–1.32) | 1.27% (0.60–2.01) | 25.3% (22.8–28.1) |
| Discovery cohort | >5 and ≤15 | 15 min | 13 / 75 | 4.32% (2.41–6.23) | 1.86% (1.02–2.80) | 8.5% (7.3–9.6) |
| Discovery cohort | >15 | 5 min | 71 / 0 | 0.00% (—†) | — | 5.4% (3.9–6.9) |
| Discovery cohort | >15 | 15 min | 71 / 0 | 0.02% (0.00–0.08) | — | 1.6% (1.0–2.3) |
| VitalDB | ≤5 | 5 min | 52 / 94 | 8.03% (6.11–10.06) | 14.87% (12.23–17.60) | 40.4% (38.0–42.7) |

| Cohort | $\lvert Href - 15 \rvert$, min | Carry-forward limit | Reference-flagged / unflagged cases | Reference-flagged → not flagged regardless | Reference-unflagged → flagged | Indeterminate |
|---|---|---|---|---|---|---|
| VitalDB | ≤5 | 15 min | 52 / 94 | 18.50% (15.23–21.65) | 18.63% (15.85–21.55) | 15.3% (13.8–16.8) |
| VitalDB | >5 and ≤15 | 5 min | 62 / 289 | 0.32% (0.12–0.57) | 0.26% (0.11–0.45) | 19.7% (18.6–21.0) |
| VitalDB | >5 and ≤15 | 15 min | 62 / 289 | 1.76% (0.97–2.74) | 0.82% (0.58–1.10) | 5.1% (4.7–5.5) |
| VitalDB | >15 | 5 min | 111 / 0 | 0.00% (—†) | — | 2.3% (1.8–3.0) |
| VitalDB | >15 | 15 min | 111 / 0 | 0.00% (—†) | — | 1.0% (0.7–1.3) |

##### *Adjacent identical values among MOVER donor cuff readings (U44 report, section 12)*

| Phase | Adjacent pairs | Identical values |
| --- | --- | --- |
| All | 1,687,444 | 7.8% |
| First 15 minutes | 184,215 | 4.6% |
| Middle | 1,417,712 | 8.3% |
| Last 15 minutes | 85,517 | 7.5% |

*Adjacent identical values: among pairs of consecutive cuff values (one value per minute) from the same donor, the proportion that are equal, by the earlier value's position in the specification window. The same algorithm was used for the 0.0% in VitalDB non-arterial-line cases (U43).*

#### Table S11.8i. S2 under the primary rule (>15 minutes): reference classification against the masked classification (U44 report, section 4; rows of Supplementary File 2, A13.2), and the share of indeterminate replicates that were reference-flagged (post hoc; added during pre-submission review)

| Cohort | Carry-forward limit | Reference classification | Cases | Flagged | Not flagged regardless | Indeterminate |
| --- | --- | --- | --- | --- | --- | --- |
| Confirmation cohort | 5 min | Flagged | 127 | 88.34% | 1.26% | 10.41% |
| Confirmation cohort | 5 min | Unflagged | 171 | 4.29% | 68.23% | 27.48% |
| Confirmation cohort | 15 min | Flagged | 127 | 91.54% | 3.23% | 5.23% |
| Confirmation cohort | 15 min | Unflagged | 171 | 5.39% | 84.98% | 9.63% |
| Discovery cohort | 5 min | Flagged | 88 | 90.88% | 0.81% | 8.31% |
| Discovery cohort | 5 min | Unflagged | 90 | 4.40% | 65.21% | 30.39% |
| Discovery cohort | 15 min | Flagged | 88 | 94.80% | 1.85% | 3.35% |
| Discovery cohort | 15 min | Unflagged | 90 | 5.46% | 84.61% | 9.93% |
| VitalDB | 5 min | Flagged | 225 | 87.89% | 1.95% | 10.16% |
| VitalDB | 5 min | Unflagged | 383 | 3.85% | 67.95% | 28.20% |
| VitalDB | 15 min | Flagged | 225 | 90.18% | 4.76% | 5.06% |
| VitalDB | 15 min | Unflagged | 383 | 5.19% | 86.97% | 7.84% |

*Each row gives the mean proportion over cases of that reference classification. Share of indeterminate masked replicates whose reference record was flagged, computed during pre-submission review from these rows (cases × proportion, summed over the two reference classes; because every case in a cohort has the same number of replicates, this equals the share among replicates): with the 5-minute limit, 22.0%, 21.1% and 17.5% in the confirmation, discovery and VitalDB cohorts; with the 15-minute limit, 28.7%, 24.8% and 27.5%; under the ≥15-minute rule with the 5-minute limit (Table S11.8g), 19.5%, 17.4% and 15.2%. When masked replicates of reference-flagged records were not flagged, 89.2%, 91.1% and 83.9% were indeterminate rather than not flagged regardless (5-minute limit); conversely, 1.35%, 1.20% and 1.66% of replicates classified as not flagged regardless had a flagged reference. These shares describe arterial reference records under transplanted cuff recording times; they are not the probability that an actual indeterminate case had more than 15 minutes below 65 mmHg, and they do not extend to cuff-monitored cases. Post hoc re-tabulation of existing outputs; no new run.*


#### S11.9 Indeterminate classifications: transitions under aggregation, coverage strata and characteristics (post hoc)

Post hoc and descriptive, using exposure data and the non-outcome variables of Table 1 only (plan, public code repository: protocol/U65_plan.md, committed before running; tags u65-plan-r1 and u65-r1; two independent runs byte-identical). No outcome data were used.

Classifications use the specification approximation (5-minute carry-forward, the higher of the two sources) unless stated. H is the number of minutes with MAP below 65 mmHg and U the number of minutes in the window not covered by any valid value after carry-forward. Under the primary rule (>15 minutes), a case is flagged if $H > 15$, indeterminate if $H \leq 15 < H + U$ and not flagged if $H + U \leq 15$; under the sensitivity rule (≥15 minutes), flagged if $H \geq 15$, indeterminate if $H < 15 \leq H + U$ and not flagged if $H + U < 15$. Five-minute median results reflect the correction described in Supplement S2 (tag u42-d3fix-r1).

**A. Arterial-line cases: classification at full resolution and with five-minute medians.**

The same arterial-line cases as in item 2 of S11.1 and in S11.3 (discovery cohort 320, confirmation cohort 534, VitalDB 745). Reference: specification approximation at full resolution; comparison: the same rules with five-minute medians of the arterial series (window start 0). The counts for the primary rule are those of S11.3 A; row percentages are added here.

**Table S11.9a.** Arterial-line cases by classification at full resolution (rows) and with five-minute medians (columns), primary rule, more than 15 minutes; n (row %).

| Cohort | Full resolution | Flagged | Indeterminate | Not flagged | Row total |
| --- | --- | --- | --- | --- | --- |
| Confirmation cohort (MOVER) (n = 534) | Flagged ($H > 15$) | 183 (73.8%) | 48 (19.4%) | 17 (6.9%) | 248 |
| | Indeterminate ($H \leq 15 < H + U$) | 2 (4.9%) | 33 (80.5%) | 6 (14.6%) | 41 |
| | Not flagged ($H + U \leq 15$) | 1 (0.4%) | 22 (9.0%) | 222 (90.6%) | 245 |
| | Column total | 186 | 103 | 245 | 534 |
| Discovery cohort (MOVER) (n = 320) | Flagged ($H > 15$) | 148 (81.8%) | 22 (12.2%) | 11 (6.1%) | 181 |
| | Indeterminate ($H \leq 15 < H + U$) | 0 (0.0%) | 21 (80.8%) | 5 (19.2%) | 26 |
| | Not flagged ($H + U \leq 15$) | 0 (0.0%) | 9 (8.0%) | 104 (92.0%) | 113 |
| | Column total | 148 | 52 | 120 | 320 |
| VitalDB (n = 745) | Flagged ($H > 15$) | 241 (82.3%) | 47 (16.0%) | 5 (1.7%) | 293 |
| | Indeterminate ($H \leq 15 < H + U$) | 5 (3.8%) | 112 (86.2%) | 13 (10.0%) | 130 |
| | Not flagged ($H + U \leq 15$) | 0 (0.0%) | 69 (21.4%) | 253 (78.6%) | 322 |
| | Column total | 246 | 228 | 271 | 745 |

**Table S11.9b.** Arterial-line cases by classification at full resolution (rows) and with five-minute medians (columns), sensitivity rule, 15 minutes or more; n (row %).

| Cohort | Full resolution | Flagged | Indeterminate | Not flagged | Row total |
| --- | --- | --- | --- | --- | --- |
| Confirmation cohort (MOVER) (n = 534) | Flagged ($H \geq 15$) | 197 (77.0%) | 42 (16.4%) | 17 (6.6%) | 256 |
| | Indeterminate ($H < 15 \leq H + U$) | 3 (6.2%) | 36 (75.0%) | 9 (18.8%) | 48 |
| | Not flagged ($H + U < 15$) | 3 (1.3%) | 24 (10.4%) | 203 (88.3%) | 230 |
| | Column total | 203 | 102 | 229 | 534 |
| Discovery cohort (MOVER) | Flagged ($H \geq 15$) | 153 | 21 (11.5%) | 8 (4.4%) | 182 |

| Cohort | Full resolution | Flagged | Indeterminate | Not flagged | Row total |
| --- | --- | --- | --- | --- | --- |
| (n = 320) | | (84.1%) | | | |
| | Indeterminate ($H < 15 \leq H + U$) | 0 (0.0%) | 27 (84.4%) | 5 (15.6%) | 32 |
| | Not flagged ($H + U < 15$) | 0 (0.0%) | 9 (8.5%) | 97 (91.5%) | 106 |
| | Column total | 153 | 57 | 110 | 320 |
| VitalDB (n = 745) | Flagged ($H \geq 15$) | 262 (83.2%) | 47 (14.9%) | 6 (1.9%) | 315 |
| | Indeterminate ($H < 15 \leq H + U$) | 15 (13.6%) | 82 (74.5%) | 13 (11.8%) | 110 |
| | Not flagged ($H + U < 15$) | 0 (0.0%) | 68 (21.2%) | 252 (78.8%) | 320 |
| | Column total | 277 | 197 | 271 | 745 |

**Table S11.9c.** Arterial-line cases flagged at full resolution that were no longer flagged with five-minute medians.

| Cohort | Rule | Flagged at full resolution | Flagged → not flagged, n | % of flagged | % of those losing the flag | Flagged → indeterminate, n | % of flagged | % of those losing the flag |
| --- | --- | --- | --- | --- | --- | --- | --- | --- |
| Confirmation cohort (MOVER) | >15 | 248 | 17 | 6.9 | 26.2 | 48 | 19.4 | 73.8 |
| | ≥15 | 256 | 17 | 6.6 | 28.8 | 42 | 16.4 | 71.2 |
| Discovery cohort (MOVER) | >15 | 181 | 11 | 6.1 | 33.3 | 22 | 12.2 | 66.7 |
| | ≥15 | 182 | 8 | 4.4 | 27.6 | 21 | 11.5 | 72.4 |
| VitalDB | >15 | 293 | 5 | 1.7 | 9.6 | 47 | 16.0 | 90.4 |
| | ≥15 | 315 | 6 | 1.9 | 11.3 | 47 | 14.9 | 88.7 |

*Indeterminate cases count as not flagged under the binary indicator. A move from flagged to indeterminate means that, under the aggregated rules, the record no longer determines the classification; it does not mean that the patient was at lower or higher risk.*

*Post hoc descriptive analysis; exposure data only.*

#### B. Indeterminate classifications by record coverage.

**Coverage.** Coverage is the number of minutes represented by valid readings divided by the engine window length; eligibility requires at least 10 readings and at least 50% coverage. Valid readings are MAP values of 20–200 mmHg within the window; one source is used per case (arterial if the window contains at least 10 valid arterial readings, otherwise cuff). When multiple readings share a time point, directly recorded MAP is preferred and the median is taken. Each reading represents the time to the next reading, for at most 15 minutes and not beyond the end of the window. The window is operating-room entry to exit (anesthesia start to end when either time is missing) in MOVER and anesthesia start to end in VitalDB, where the per-minute median series is used. Code: 03_intraop_bp_exposure.R lines 29–32 and 125–183; R/UC0b3_exposure.R lines 56–59 and R/UC0_lib.R lines 83–89; U3b_vitaldb_cohort_r2.R lines 107–115; R_exposure_engine.R lines 14–43. Values were read from the existing case-level exposure files (discovery and confirmation cohorts) or recomputed with the frozen function (VitalDB).

**Coverage and the classification.** In every case across the three cohorts (confirmation 1,690 of 1,690; discovery 730 of 730; VitalDB 1,363 of 1,363), coverage equaled $1 - U/\text{window length}$, where $U$ is the uncovered time for the engine combination in the registered module M (tolerance $10^{-6}$). Coverage and the engine classification therefore share the same $U$: the larger $U$, the lower the coverage and the more easily $H + U$ exceeds 15.

The uncovered time of the specification approximation is a different quantity: the window starts at the first valid reading at or after the later of anesthesia start and room entry and ends at room exit (VitalDB: recording start and end replace room entry and exit), the carry-forward limit is 5 minutes, and the higher of the two sources is used at each time point. It is computed from the same readings, so the two remain related; the median (IQR) of the specification $U$ is shown for each stratum.

**Table S11.9d.** Classification by coverage stratum, all cases (specification approximation at full resolution, more than 15 minutes).

| Cohort | Coverage | N | Flagged, n (%) | Indeterminate, n/N (%) | Not flagged, n (%) | Specification U, min, median (IQR) | Engine combination: flagged / indeterminate / not flagged, n |
|---|---|---|---|---|---|---|---|
| Confirmation cohort (MOVER) | [0.50, 0.70) | 36 | 8 (22.2%) | 23/36 (63.9%) | 5 (13.9%) | 120.5 (68.8–194.2) | 13 / 23 / 0 |
| | [0.70, 0.90) | 163 | 42 (25.8%) | 45/163 (27.6%) | 76 (46.6%) | 4.0 (0.0–17.0) | 45 / 113 / 5 |
| | [0.90, 1.00] | 1,491 | 438 (29.4%) | 254/1,491 (17.0%) | 799 (53.6%) | 3.0 (1.0–9.0) | 458 / 366 / 667 |
| | of which 1.00 | 3 | 2 (66.7%) | 0/3 (0.0%) | 1 (33.3%) | 0.0 (0.0–4.0) | 2 / 0 / 1 |
| | All | 1,690 | 488 (28.9%) | 322/1,690 (19.1%) | 880 (52.1%) | — | 516 / 502 / 672 |
| Discovery cohort (MOVER) | [0.50, 0.70) | 6 | 1 (16.7%) | 5/6 (83.3%) | 0 (0.0%) | 250.0 (209.0–262.5) | 2 / 4 / 0 |
| | [0.70, 0.90) | 80 | 28 (35.0%) | 21/80 (26.2%) | 31 (38.8%) | 4.0 (1.0–19.0) | 24 / 56 / 0 |
| | [0.90, 1.00] | 644 | 236 (36.6%) | 108/644 (16.8%) | 300 (46.6%) | 4.0 (1.0–9.0) | 245 / 153 / 246 |
| | of which 1.00 | 1 | 0 (0.0%) | 0/1 (0.0%) | 1 (100.0%) | 2.0 (2.0–2.0) | 1 / 0 / 0 |
| | All | 730 | 265 (36.3%) | 134/730 (18.4%) | 331 (45.3%) | — | 271 / 213 / 246 |
| VitalDB | [0.50, 0.70) | 14 | 4 (28.6%) | 2/14 (14.3%) | 8 (57.1%) | 6.8 (5.5–8.2) | 4 / 10 / 0 |
| | [0.70, 0.90) | 496 | 134 (27.0%) | 121/496 (24.4%) | 241 (48.6%) | 6.3 (5.3–8.5) | 134 / 353 / 9 |
| | [0.90, 1.00] | 853 | 337 (39.5%) | 179/853 (21.0%) | 337 (39.5%) | 5.9 (5.3–8.2) | 352 / 316 / 185 |
| | of which 1.00 | 0 | 0 | 0/0 | 0 | — | 0 / 0 / 0 |
| | All | 1,363 | 475 (34.8%) | 302/1,363 (22.2%) | 586 (43.0%) | — | 490 / 679 / 194 |

**Table S11.9e.** Classification by coverage stratum, arterial-line cases (specification approximation at full resolution, more than 15 minutes).

| Cohort | Coverage | N | Flagged, n (%) | Indeterminate, n/N (%) | Not flagged, n (%) | Specification U, min, median (IQR) | Engine combination: flagged / indeterminate / not flagged, n |
|---|---|---|---|---|---|---|---|
| Confirmation cohort (MOVER) | [0.50, 0.70) | 10 | 4 (40.0%) | 1/10 (10.0%) | 5 (50.0%) | 2.0 (0.0–14.5) | 4 / 6 / 0 |
| | [0.70, 0.90) | 125 | 37 (29.6%) | 16/125 (12.8%) | 72 (57.6%) | 2.0 (0.0–6.0) | 34 / 91 / 0 |
| | [0.90, 1.00] | 399 | 207 (51.9%) | 24/399 (6.0%) | 168 (42.1%) | 1.0 (0.0–4.0) | 216 / 178 / 5 |
| | of which 1.00 | 1 | 1 (100.0%) | 0/1 (0.0%) | 0 (0.0%) | 0.0 (0.0–0.0) | 1 / 0 / 0 |
| | All | 534 | 248 (46.4%) | 41/534 (7.7%) | 245 (45.9%) | — | 254 / 275 / 5 |
| Discovery cohort (MOVER) | [0.50, 0.70) | 0 | 0 | 0/0 | 0 | — | 0 / 0 / 0 |
| | [0.70, 0.90) | 67 | 27 (40.3%) | 9/67 (13.4%) | 31 (46.3%) | 3.0 (0.0–8.5) | 23 / 44 / 0 |
| | [0.90, 1.00] | 253 | 154 (60.9%) | 17/253 (6.7%) | 82 (32.4%) | 2.0 (0.0–5.0) | 159 / 92 / 2 |
| | of which 1.00 | 1 | 0 (0.0%) | 0/1 (0.0%) | 1 (100.0%) | 2.0 (2.0–2.0) | 1 / 0 / 0 |
| | All | 320 | 181 (56.6%) | 26/320 (8.1%) | 113 (35.3%) | — | 182 / 136 / 2 |
| VitalDB | [0.50, 0.70) | 5 | 1 (20.0%) | 1/5 (20.0%) | 3 (60.0%) | 5.4 (5.4–5.5) | 1 / 4 / 0 |
| | [0.70, 0.90) | 278 | 92 (33.1%) | 58/278 (20.9%) | 128 (46.0%) | 5.5 (5.1–6.1) | 90 / 188 / 0 |
| | [0.90, 1.00] | 462 | 200 (43.3%) | 71/462 (15.4%) | 191 (41.3%) | 5.4 (4.9–5.8) | 212 / 193 / 57 |
| | of which 1.00 | 0 | 0 | 0/0 | 0 | — | 0 / 0 / 0 |
| | All | 745 | 293 (39.3%) | 130/745 (17.4%) | 322 (43.2%) | — | 303 / 385 / 57 |

**Table S11.9f.** Classification by coverage stratum, other cases (fewer than 10 valid arterial records) (specification approximation at full resolution, more than 15 minutes).

| Cohort | Coverage | N | Flagged, n (%) | Indeterminate, n/N (%) | Not flagged, n (%) | Specification U, min, median (IQR) | Engine combination: flagged / indeterminate / not flagged, n |
| --- | --- | --- | --- | --- | --- | --- | --- |
| Confirmation cohort (MOVER) | [0.50, 0.70) | 26 | 4 (15.4%) | 22/26 (84.6%) | 0 (0.0%) | 154.5 (119.2–222.0) | 9 / 17 / 0 |
| | [0.70, 0.90) | 38 | 5 (13.2%) | 29/38 (76.3%) | 4 (10.5%) | 97.5 (23.8–138.0) | 11 / 22 / 5 |
| | [0.90, 1.00] | 1,092 | 231 (21.2%) | 230/1,092 (21.1%) | 631 (57.8%) | 5.0 (1.0–11.0) | 242 / 188 / 662 |
| | of which 1.00 | 2 | 1 (50.0%) | 0/2 (0.0%) | 1 (50.0%) | 4.0 (2.0–6.0) | 1 / 0 / 1 |
| | All | 1,156 | 240 (20.8%) | 281/1,156 (24.3%) | 635 (54.9%) | — | 262 / 227 / 667 |
| Discovery cohort (MOVER) | [0.50, 0.70) | 6 | 1 (16.7%) | 5/6 (83.3%) | 0 (0.0%) | 250.0 (209.0–262.5) | 2 / 4 / 0 |
| | [0.70, 0.90) | 13 | 1 (7.7%) | 12/13 (92.3%) | 0 (0.0%) | 144.0 (91.0–161.0) | 1 / 12 / 0 |
| | [0.90, 1.00] | 391 | 82 (21.0%) | 91/391 (23.3%) | 218 (55.8%) | 5.0 (2.0–12.0) | 86 / 61 / 244 |
| | of which 1.00 | 0 | 0 | 0/0 | 0 | — | 0 / 0 / 0 |
| | All | 410 | 84 (20.5%) | 108/410 (26.3%) | 218 (53.2%) | — | 89 / 77 / 244 |
| VitalDB | [0.50, 0.70) | 9 | 3 (33.3%) | 1/9 (11.1%) | 5 (55.6%) | 7.0 (6.7–8.4) | 3 / 6 / 0 |
| | [0.70, 0.90) | 218 | 42 (19.3%) | 63/218 (28.9%) | 113 (51.8%) | 8.0 (7.0–10.3) | 44 / 165 / 9 |
| | [0.90, 1.00] | 391 | 137 (35.0%) | 108/391 (27.6%) | 146 (37.3%) | 8.0 (6.5–10.8) | 140 / 123 / 128 |
| | of which 1.00 | 0 | 0 | 0/0 | 0 | — | 0 / 0 / 0 |
| | All | 618 | 182 (29.4%) | 172/618 (27.8%) | 264 (42.7%) | — | 187 / 294 / 137 |

*Coverage is the proportion used for eligibility (minutes represented by valid readings, each carried forward for up to 15 minutes, divided by the engine window; one source per case). It is computed from the same readings as the indeterminate classification, and shares the uncovered time U used to classify cases under the engine rules; it does not share U with the specification rules, which differ in window, carry-forward limit and source rule. Differences between strata are therefore partly definitional.*

*Post hoc descriptive analysis; exposure data only. Estimates apply only to cases with at least 50% coverage.*

**Table S11.9g.** Classification by coverage of the specification window (1 − specification U / specification window length), all cases. This auxiliary measure shares the uncovered time U with the specification classification, so differences between strata are largely definitional.

| Cohort | Coverage | N | Flagged, n (%) | Indeterminate, n/N (%) | Not flagged, n (%) | Specification U, min, median (IQR) | Engine combination: flagged / indeterminate / not flagged, n |
| --- | --- | --- | --- | --- | --- | --- | --- |
| Confirmation cohort (MOVER) | <0.50 | 40 | 6 (15.0%) | 34/40 (85.0%) | 0 (0.0%) | 153.0 (120.0–220.0) | 15 / 25 / 0 |
| | [0.50, 0.70) | 29 | 7 (24.1%) | 22/29 (75.9%) | 0 (0.0%) | 84.0 (64.0–116.0) | 11 / 16 / 2 |
| | [0.70, 0.90) | 61 | 23 (37.7%) | 38/61 (62.3%) | 0 (0.0%) | 39.0 (29.0–53.0) | 23 / 21 / 17 |

| Cohort | Coverage | N | Flagged, n (%) | Indeterminate, n/N (%) | Not flagged, n (%) | Specification U, min, median (IQR) | Engine combination: flagged / indeterminate / not flagged, n |
|---|---|---|---|---|---|---|---|
| | [0.90, 1.00] | 1,560 | 452 (29.0%) | 228/1,560 (14.6%) | 880 (56.4%) | 3.0 (1.0–7.0) | 467 / 440 / 653 |
| | of which 1.00 | 378 | 114 (30.2%) | 0/378 (0.0%) | 264 (69.8%) | 0.0 (0.0–0.0) | 119 / 139 / 120 |
| Discovery cohort (MOVER) | <0.50 | 13 | 2 (15.4%) | 11/13 (84.6%) | 0 (0.0%) | 196.0 (155.0–265.0) | 3 / 10 / 0 |
| | [0.50, 0.70) | 10 | 2 (20.0%) | 8/10 (80.0%) | 0 (0.0%) | 95.0 (73.5–142.5) | 3 / 7 / 0 |
| | [0.70, 0.90) | 26 | 11 (42.3%) | 15/26 (57.7%) | 0 (0.0%) | 38.0 (28.0–56.0) | 12 / 6 / 8 |
| | [0.90, 1.00] | 681 | 250 (36.7%) | 100/681 (14.7%) | 331 (48.6%) | 3.0 (1.0–8.0) | 253 / 190 / 238 |
| | of which 1.00 | 170 | 77 (45.3%) | 0/170 (0.0%) | 93 (54.7%) | 0.0 (0.0–0.0) | 76 / 49 / 45 |
| VitalDB | <0.50 | 0 | 0 | 0/0 | 0 | — | 0 / 0 / 0 |
| | [0.50, 0.70) | 2 | 0 (0.0%) | 2/2 (100.0%) | 0 (0.0%) | 74.3 (53.1–95.5) | 0 / 2 / 0 |
| | [0.70, 0.90) | 49 | 11 (22.4%) | 29/49 (59.2%) | 9 (18.4%) | 16.9 (13.5–21.9) | 11 / 26 / 12 |
| | [0.90, 1.00] | 1,312 | 464 (35.4%) | 271/1,312 (20.7%) | 577 (44.0%) | 6.0 (5.3–8.0) | 479 / 651 / 182 |
| | of which 1.00 | 30 | 14 (46.7%) | 0/30 (0.0%) | 16 (53.3%) | 0.0 (0.0–0.0) | 12 / 14 / 4 |

*Post hoc descriptive analysis; exposure data only.*

Case pools (49,956 MOVER anesthetics and 3,544 VitalDB cases with an arterial channel, S11.6) were not stratified because their case-level results do not include coverage; computing it would require rescanning the databases.

#### C. Patient, operative and monitoring characteristics of flagged, indeterminate and not flagged cases.

All cases of each cohort, grouped by the specification approximation at full resolution (more than 15 minutes). Variables are the non-outcome rows of Table 1 (same definitions) and monitoring characteristics. In Tables S11.9h and S11.9i, ASA classes 3 and 4–5 are combined, as are the smaller procedure groups, so that no MOVER count below 11 is shown; standardized differences of the combined rows were computed from the counts shown. Values are n (%) or median (IQR); percentages use the non-missing values of each group. Standardized differences compare the indeterminate group with each of the other two groups (indeterminate minus comparison). For continuous variables, each equals the difference in means divided by the pooled standard deviation; for binary variables and each categorical level, the difference in proportions divided by $\sqrt{[(p_1(1 - p_1) + p_2(1 - p_2))/2]}$.

**Table S11.9h.** Confirmation cohort (MOVER): patient, operative and monitoring characteristics by classification.

| Characteristic | Flagged (n = 488) | Indeterminate (n = 322) | Not flagged (n = 880) | Standardized difference, indeterminate vs flagged | Standardized difference, indeterminate vs not flagged |
| --- | --- | --- | --- | --- | --- |
| Age, yr | 60 (47–70) | 59 (47–66) | 60 (47–69) | -0.12 | -0.05 |
| Sex: Female | 316 (64.8) | 216 (67.1) | 538 (61.1) | 0.05 | 0.12 |
| Sex: Male | 172 (35.2) | 106 (32.9) | 342 (38.9) | -0.05 | -0.12 |
| ASA physical status: 1–2 | 133 (27.3) | 123 (38.2) | 335 (38.1) | 0.23 | 0.00 |
| ASA physical status: 3–5 | 355 (72.7) | 199 (61.8) | 545 (61.9) | -0.23 | 0.00 |
| Procedure group: Colorectal | 89 (18.2) | 113 (35.1) | 211 (24.0) | 0.39 | 0.25 |
| Procedure group: Upper gastrointestinal or hepatopancreatobiliary | 74 (15.2) | 16 (5.0) | 74 (8.4) | -0.34 | -0.14 |
| Procedure group: Cystectomy, nephrectomy or nephroureterectomy | 109 (22.3) | 58 (18.0) | 231 (26.3) | -0.11 | -0.20 |
| Procedure group: Prostatectomy | 11 (2.3) | 17 (5.3) | 51 (5.8) | 0.16 | -0.02 |
| Procedure group: | 113 | 79 (24.5) | 221 | 0.03 | -0.01 |

| Characteristic | Flagged (n = 488) | Indeterminate (n = 322) | Not flagged (n = 880) | Standardized difference, indeterminate vs flagged | Standardized difference, indeterminate vs not flagged |
| --- | --- | --- | --- | --- | --- |
| Hysterectomy | (23.2) | | (25.1) | | |
| Procedure group: Exenteration, cytoreduction or HIPEC | 92 (18.9) | 39 (12.1) | 92 (10.5) | -0.19 | 0.05 |
| Minimally invasive approach | 190 (38.9) | 199 (61.8) | 544 (61.8) | 0.47 | 0.00 |
| Case duration, min | 377 (260–525) | 282 (231–365) | 265 (203–349) | -0.58 | 0.13 |
| Arterial line | 248 (50.8) | 41 (12.7) | 245 (27.8) | -0.90 | -0.38 |
| Cumulative minutes with MAP <65 mmHg (engine) | 32.0 (23.0–51.2) | 8.0 (1.2–13.0) | 2.0 (0.0–6.0) | -1.34 | 0.81 |
| More than 15 minutes with MAP <65 mmHg (engine) | 479 (98.2) | 28 (8.7) | 9 (1.0) | -4.05 | 0.36 |
| Hypertension | 90 (18.4) | 49 (15.2) | 135 (15.3) | -0.09 | 0.00 |
| Diabetes | 46 (9.4) | 26 (8.1) | 71 (8.1) | -0.05 | 0.00 |
| Chronic kidney disease | 21 (4.3) | <11 | masked | masked | masked |
| Anemia | 74 (15.2) | 39 (12.1) | 115 (13.1) | -0.09 | -0.03 |
| Specification window length, min | 370 (251–517) | 273 (222–356) | 258 (196–341) | -0.59 | 0.12 |
| Valid readings in the specification window, n | 164 (73–472) | 63 (47–90) | 83 (58–169) | -0.88 | -0.34 |
| Minutes with MAP <65 mmHg under the specification approximation (H) | 30.0 (22.0–48.0) | 8.0 (1.2–12.0) | 2.0 (0.0–6.0) | -1.38 | 0.81 |
| Uncovered minutes under the specification approximation (U) | 4.0 (1.0–9.0) | 17.0 (9.0–32.8) | 2.0 (0.0–5.0) | 0.57 | 0.78 |
| Coverage (eligibility definition), % | 96.6 (93.9–98.0) | 97.2 (92.7–98.0) | 97.0 (94.7–97.9) | -0.28 | -0.34 |

*No missing values.*

**Table S11.9i.** Discovery cohort (MOVER): patient, operative and monitoring characteristics by classification.

| Characteristic | Flagged (n = 265) | Indeterminate (n = 134) | Not flagged (n = 331) | Standardized difference, indeterminate vs flagged | Standardized difference, indeterminate vs not flagged |
| --- | --- | --- | --- | --- | --- |

| Characteristic | Flagged (n = 265) | Indeterminate (n = 134) | Not flagged (n = 331) | Standardized difference, indeterminate vs flagged | Standardized difference, indeterminate vs not flagged |
|---|---|---|---|---|---|
| Age, yr | 65 (56–72) | 60 (53–71) | 65 (55–74) | -0.22 | -0.17 |
| Sex: Female | 113 (42.6) | 69 (51.5) | 139 (42.0) | 0.18 | 0.19 |
| Sex: Male | 152 (57.4) | 65 (48.5) | 192 (58.0) | -0.18 | -0.19 |
| ASA physical status: 1–2 | 29 (10.9) | 22 (16.4) | 63 (19.0) | 0.16 | -0.07 |
| ASA physical status: 3–5 | 236 (89.1) | 112 (83.6) | 268 (81.0) | -0.16 | 0.07 |
| Procedure group: Colorectal | 104 (39.2) | 100 (74.6) | 225 (68.0) | 0.77 | 0.15 |
| Procedure group: Pancreatic | 130 (49.1) | 16 (11.9) | 38 (11.5) | -0.88 | 0.01 |
| Procedure group: Gastric, esophageal or hepatobiliary | 31 (11.7) | 18 (13.4) | 68 (20.5) | 0.05 | -0.19 |
| Minimally invasive approach | 151 (57.0) | 107 (79.9) | 266 (80.4) | 0.51 | -0.01 |
| Case duration, min | 473 (323–660) | 338 (239–412) | 280 (222–386) | -0.83 | 0.23 |
| Arterial line | 181 (68.3) | 26 (19.4) | 113 (34.1) | -1.13 | -0.34 |
| Cumulative minutes with MAP <65 mmHg (engine) | 39.0 (24.0–67.0) | 6.0 (2.0–12.0) | 3.0 (0.0–6.0) | -1.45 | 0.63 |
| More than 15 minutes with MAP <65 mmHg (engine) | 259 (97.7) | 8 (6.0) | 4 (1.2) | -4.64 | 0.26 |
| Hypertension | 61 (23.0) | 18 (13.4) | 59 (17.8) | -0.25 | -0.12 |
| Diabetes | 41 (15.5) | 11 (8.2) | 23 (6.9) | -0.23 | 0.05 |
| Chronic kidney disease | <11 | <11 | <11 | masked | masked |
| Anemia | 45 (17.0) | 12 (9.0) | 56 (16.9) | -0.24 | -0.24 |
| Specification window length, min | 467 (315–653) | 330 (234–402) | 275 (216–381) | -0.83 | 0.22 |
| Valid readings in the specification window, n | 382 (100–630) | 78 (49–110) | 95 (64–254) | -1.12 | -0.28 |
| Minutes with MAP <65 mmHg under the specification approximation (H) | 36.0 (23.0–64.0) | 5.5 (2.0–11.0) | 3.0 (0.0–6.0) | -1.48 | 0.61 |
| Uncovered minutes under the specification | 3.0 (0.0–8.0) | 18.0 (11.0–28.8) | 2.0 (0.0–5.0) | 0.56 | 0.83 |

| Characteristic | Flagged (n = 265) | Indeterminate (n = 134) | Not flagged (n = 331) | Standardized difference, indeterminate vs flagged | Standardized difference, indeterminate vs not flagged |
| --- | --- | --- | --- | --- | --- |
| approximation (U) | | | | | |
| Coverage (eligibility definition), % | 96.3 (94.0–97.7) | 96.8 (92.8–98.2) | 97.1 (94.5–98.1) | -0.22 | -0.29 |

*No missing values.*

**Table S11.9j.** VitalDB: patient, operative and monitoring characteristics by classification.

| Characteristic | Flagged (n = 475) | Indeterminate (n = 302) | Not flagged (n = 586) | Standardized difference, indeterminate vs flagged | Standardized difference, indeterminate vs not flagged |
| --- | --- | --- | --- | --- | --- |
| Age, yr | 66 (58–74) | 63 (56–72) | 62 (55–69) | -0.15 | 0.14 |
| Sex: Female | 207 (43.6) | 129 (42.7) | 226 (38.6) | -0.02 | 0.08 |
| Sex: Male | 268 (56.4) | 173 (57.3) | 360 (61.4) | 0.02 | -0.08 |
| ASA physical status: 1–2 | 431 (92.3) | 288 (95.7) | 543 (93.3) | 0.14 | 0.10 |
| ASA physical status: 3 | 36 (7.7) | 13 (4.3) | 37 (6.4) | -0.14 | -0.09 |
| ASA physical status: 4–5 | 0 (0.0) | 0 (0.0) | 2 (0.3) | — | -0.08 |
| Procedure group: Colorectal | 183 (38.5) | 172 (57.0) | 313 (53.4) | 0.38 | 0.07 |
| Procedure group: Gastric | 219 (46.1) | 103 (34.1) | 235 (40.1) | -0.25 | -0.12 |
| Procedure group: Pancreatic | 73 (15.4) | 27 (8.9) | 38 (6.5) | -0.20 | 0.09 |
| Minimally invasive approach | 239 (50.3) | 160 (53.0) | 363 (61.9) | 0.05 | -0.18 |
| Case duration, min | 275 (210–335) | 232 (165–284) | 225 (160–285) | -0.50 | 0.01 |
| Arterial line | 293 (61.7) | 130 (43.0) | 322 (54.9) | -0.38 | -0.24 |
| Cumulative minutes with MAP <65 mmHg (engine) | 28.0 (20.0–43.0) | 11.0 (8.0–13.0) | 2.4 (0.0–6.0) | -1.50 | 1.59 |
| More than 15 minutes with MAP <65 mmHg (engine) | 467 (98.3) | 18 (6.0) | 5 (0.9) | -4.85 | 0.28 |
| Specification window length, min | 262 (197–319) | 213 (152–270) | 214 (148–271) | -0.50 | 0.03 |
| Valid readings in the | 201 (94– | 101 (61–224) | 149 (64– | -0.55 | -0.17 |

| Characteristic | Flagged (n = 475) | Indeterminate (n = 302) | Not flagged (n = 586) | Standardized difference, indeterminate vs flagged | Standardized difference, indeterminate vs not flagged |
| --- | --- | --- | --- | --- | --- |
| specification window, n | 298) | | 247) | | |
| Minutes with MAP <65 mmHg under the specification approximation (H) | 27.0 (20.5–42.0) | 11.0 (8.0–13.0) | 2.0 (0.0–5.0) | -1.54 | 1.72 |
| Uncovered minutes under the specification approximation (U) | 5.9 (5.3–7.8) | 8.0 (5.8–12.6) | 5.8 (5.2–7.4) | 0.44 | 0.66 |
| Coverage (eligibility definition), % | 92.8 (89.0–95.8) | 91.3 (86.9–94.9) | 91.0 (85.9–94.9) | -0.23 | 0.03 |

*Missing values (flagged / indeterminate / not flagged): ASA physical status 8 / 1 / 4.*

*Post hoc descriptive comparison of patient, operative and monitoring characteristics; no outcome data were read. Groups are defined by the specification approximation at full resolution (>15 minutes). Differences between groups describe their composition and monitoring; they do not indicate lower or higher patient risk.*

*Hypertension, diabetes, chronic kidney disease, and anemia were coded here from MOVER diagnoses and are therefore omitted for VitalDB. For VitalDB, Table 1 reports hypertension and diabetes from preoperative fields, whereas chronic kidney disease and anemia, defined from laboratory values, are not shown. The longest interval between readings was not described: the earlier post hoc analysis (S11.5) kept only summaries, not case-level values.*

#### S11.10 Cases excluded for inadequate blood-pressure data (post hoc)

Post hoc and descriptive, using exposure data and the non-outcome variables of Table 1 only (plan, public code repository: protocol/U67_plan.md, committed before running; tags u67-plan-r1 and u67-r1; two independent runs byte-identical). No outcome data were read.

Each cohort's selection was rebuilt with the original frozen functions to the step requiring adequate intraoperative blood-pressure data: at least 10 valid readings (MAP 20–200 mmHg) in the engine window and at least 50% coverage. As in S11.9, coverage is the number of minutes represented by valid readings (each carried forward up to 15 minutes) divided by the window length. The engine window is operating-room entry to exit (anesthesia start to end when either time is missing) in MOVER and anesthesia start to end in VitalDB, where the per-minute median series is used. In VitalDB, one earlier step of the original selection (excluding records whose discharge preceded the end of surgery) was not repeated, because it requires a discharge time; it had excluded no case (1,378 before and after), so the rebuilt cases are the same, as the counts below confirm.

**Table S11.10a.** Cases before and after the blood-pressure data step.

| | Confirmation cohort (MOVER) | Discovery cohort (MOVER) | VitalDB |
|---|---|---|---|
| Cases before this step, n (patients) | 2,010 (1,923) | 823 (780) | 1,372 (1,372) |
| Adequate blood-pressure data, n (patients) | 1,776 (1,732) | 758 (735) | 1,363 (1,363) |
| Excluded, n (% of cases before this step) | 234 (11.6) | 65 (7.9) | 9 (0.7) |
| Patients with an excluded case, n | 227 | 65 | 9 |
| of whom with another case with adequate data, n | 36 | 20 | 0 |
| of whom in the final cohort, n | 35 | 20 | 0 |
| Final cohort, n | 1,690 | 730 | 1,363 |

*Cases are operations (MOVER) or recordings (VitalDB); patients are counted by medical record number (MOVER) or subject identifier (VitalDB). Between this step and the final cohort, MOVER cohorts excluded dialysis or end-stage renal disease and kept the first eligible operation per patient; the discovery cohort also required complete covariates, which excluded no patients (Fig. 1). In VitalDB, patients with two or more operations had been excluded before this step. Patients were counted as excluded at this step when none of their cases had adequate data: 191 of 1,923 patients (9.9%) in the confirmation cohort, 45 of 780 (5.8%) in the discovery cohort and 9 of 1,372 (0.7%) in VitalDB.*

**Table S11.10b.** Reasons for exclusion (mutually exclusive, assigned in this order) and description of the excluded cases.

| | Confirmation cohort (MOVER) | Discovery cohort (MOVER) | VitalDB |
| --- | --- | --- | --- |
| Excluded cases, n | 234 | 65 | 9 |
| Engine window undefined (no usable operating-room or anesthesia times), n (%) | 46 (19.7) | 22 (33.8) | 0 (0.0) |
| No valid reading in the engine window, n (%) | 125 (53.4) | 35 (53.8) | 0 (0.0) |
| 1–9 valid readings, n (%) | 25 (10.7) | 3 (4.6) | 1 (11.1) |
| 10 or more valid readings, coverage below 50%, n (%) | 38 (16.2) | 5 (7.7) | 8 (88.9) |
| Window length, min, median (IQR) | 286 (215–396); n = 188 | 339 (260–443); n = 43 | 289 (280–360); n = 9 |
| Valid readings in the window, n, median (IQR) | 0 (0–6); n = 188 | 0 (0–0); n = 43 | 89 (41–91); n = 9 |
| Coverage, %, median (IQR) | 34.1 (20.4–41.8); n = 63 | 24.6 (6.4–35.3); n = 8 | 31.0 (24.3–35.7); n = 9 |
| Arterial line (Table 1 definition), n (%) | 22 (9.4) | 1 (1.5) | 8 (88.9) |
| Any valid arterial reading in the window, n (%) | 22 (9.4) | 1 (1.5) | 8 (88.9) |

*For cases without a valid reading, coverage is undefined and excluded from the median. The Table 1 definition of an arterial line requires at least 10 valid arterial readings in the window, so it cannot apply to cases with fewer than 10 readings; the last row counts cases with at least one valid arterial reading.*

**Classification under the specification approximation.** All cases before the blood-pressure step were classified with the frozen functions of the registered module M (specification approximation at full resolution, 5-minute carry-forward, the higher of the two sources). H is the number of minutes with MAP below 65 mmHg and U the number of minutes in the specification window not covered by any valid value after carry-forward. Under the primary rule (>15 minutes) a case is flagged if $H > 15$, indeterminate if $H \leq 15 < H + U$ and not flagged if $H + U \leq 15$; under the sensitivity rule (≥15 minutes) flagged if $H \geq 15$, indeterminate if $H < 15 \leq H + U$ and not flagged if $H + U < 15$. A case is not computable when its specification window is undefined (for example, no valid reading at or after the window start). Arterial-line cases are those with at least 10 valid arterial records in the engine window (the condition of module M). In each final cohort, classifications agree case by case with the registered module M results after the correction described in Supplement S2 (tag u42-d3fix-r1).

**Table S11.10c.** Classification of all cases before the blood-pressure step, primary rule (more than 15 minutes).

| Cohort | Cases | n | Flagged, n (%) | Indeterminate, n (%) | Not flagged, n (%) | Not computable, n (%) | Indeterminate, % | Indeterminate or not computable, % |
|---|---|---|---|---|---|---|---|---|
| Confirmation cohort (MOVER) | Adequate data | 1,776 | 518 (29.2) | 336 (18.9) | 922 (51.9) | 0 (0.0) | 18.9 | 18.9 |
| | Excluded | 234 | 17 (7.3) | 40 (17.1) | 5 (2.1) | 172 (73.5) | 17.1 | 90.6 |
| | Total | 2,010 | 535 (26.6) | 376 (18.7) | 927 (46.1) | 172 (8.6) | 18.7 | 27.3 |
| Discovery cohort (MOVER) | Adequate data | 758 | 277 (36.5) | 137 (18.1) | 344 (45.4) | 0 (0.0) | 18.1 | 18.1 |
| | Excluded | 65 | 1 (1.5) | 6 (9.2) | 1 (1.5) | 57 (87.7) | 9.2 | 96.9 |
| | Total | 823 | 278 (33.8) | 143 (17.4) | 345 (41.9) | 57 (6.9) | 17.4 | 24.3 |
| VitalDB | Adequate data | 1,363 | 475 (34.8) | 302 (22.2) | 586 (43.0) | 0 (0.0) | 22.2 | 22.2 |
| | Excluded | 9 | 3 (33.3) | 3 (33.3) | 3 (33.3) | 0 (0.0) | 33.3 | 33.3 |
| | Total | 1,372 | 478 (34.8) | 305 (22.2) | 589 (42.9) | 0 (0.0) | 22.2 | 22.2 |

**Table S11.10d.** Classification of all cases before the blood-pressure step, sensitivity rule (15 minutes or more).

| Cohort | Cases | n | Flagged, n (%) | Indeterminate, n (%) | Not flagged, n (%) | Not computable, n (%) | Indeterminate, % | Indeterminate or not computable, % |
|---|---|---|---|---|---|---|---|---|
| Confirmation cohort (MOVER) | Adequate data | 1,776 | 556 (31.3) | 345 (19.4) | 875 (49.3) | 0 (0.0) | 19.4 | 19.4 |
| | Excluded | 234 | 17 (7.3) | 40 (17.1) | 5 (2.1) | 172 (73.5) | 17.1 | 90.6 |
| | Total | 2,010 | 573 (28.5) | 385 (19.2) | 880 (43.8) | 172 (8.6) | 19.2 | 27.7 |
| Discovery cohort (MOVER) | Adequate data | 758 | 289 (38.1) | 143 (18.9) | 326 (43.0) | 0 (0.0) | 18.9 | 18.9 |
| | Excluded | 65 | 1 (1.5) | 6 (9.2) | 1 (1.5) | 57 (87.7) | 9.2 | 96.9 |
| | Total | 823 | 290 (35.2) | 149 (18.1) | 327 (39.7) | 57 (6.9) | 18.1 | 25.0 |
| VitalDB | Adequate data | 1,363 | 509 (37.3) | 270 (19.8) | 584 (42.8) | 0 (0.0) | 19.8 | 19.8 |
| | Excluded | 9 | 3 (33.3) | 3 (33.3) | 3 (33.3) | 0 (0.0) | 33.3 | 33.3 |
| | Total | 1,372 | 512 (37.3) | 273 (19.9) | 587 (42.8) | 0 (0.0) | 19.9 | 19.9 |

**Table S11.10e.** Arterial-line cases, primary rule (more than 15 minutes).

| Cohort | Cases | n | Flagged, n (%) | Indeterminate, n (%) | Not flagged, n (%) | Not computable, n (%) | Indeterminate, % | Indeterminate or not computable, % |
|---|---|---|---|---|---|---|---|---|
| Confirmation cohort (MOVER) | Adequate data | 581 | 271 (46.6) | 44 (7.6) | 266 (45.8) | 0 (0.0) | 7.6 | 7.6 |
| | Excluded | 22 | 14 (63.6) | 4 (18.2) | 4 (18.2) | 0 (0.0) | 18.2 | 18.2 |
| | Total | 603 | 285 (47.3) | 48 (8.0) | 270 (44.8) | 0 (0.0) | 8.0 | 8.0 |
| Discovery cohort (MOVER) | Adequate data | 334 | 189 (56.6) | 27 (8.1) | 118 (35.3) | 0 (0.0) | 8.1 | 8.1 |
| | Excluded | 1 | 0 (0.0) | 0 (0.0) | 1 (100.0) | 0 (0.0) | 0.0 | 0.0 |
| | Total | 335 | 189 (56.4) | 27 (8.1) | 119 (35.5) | 0 (0.0) | 8.1 | 8.1 |
| VitalDB | Adequate data | 745 | 293 (39.3) | 130 (17.4) | 322 (43.2) | 0 (0.0) | 17.4 | 17.4 |
| | Excluded | 8 | 3 (37.5) | 2 (25.0) | 3 (37.5) | 0 (0.0) | 25.0 | 25.0 |
| | Total | 753 | 296 (39.3) | 132 (17.5) | 325 (43.2) | 0 (0.0) | 17.5 | 17.5 |

**Table S11.10f.** Other cases (fewer than 10 valid arterial records), primary rule (more than 15 minutes).

| Cohort | Cases | n | Flagged, n (%) | Indeterminate, n (%) | Not flagged, n (%) | Not computable, n (%) | Indeterminate, % | Indeterminate or not computable, % |
|---|---|---|---|---|---|---|---|---|
| Confirmation cohort (MOVER) | Adequate data | 1,195 | 247 (20.7) | 292 (24.4) | 656 (54.9) | 0 (0.0) | 24.4 | 24.4 |
| | Excluded | 212 | 3 (1.4) | 36 (17.0) | 1 (0.5) | 172 (81.1) | 17.0 | 98.1 |
| | Total | 1,407 | 250 (17.8) | 328 (23.3) | 657 (46.7) | 172 (12.2) | 23.3 | 35.5 |
| Discovery cohort (MOVER) | Adequate data | 424 | 88 (20.8) | 110 (25.9) | 226 (53.3) | 0 (0.0) | 25.9 | 25.9 |
| | Excluded | 64 | 1 (1.6) | 6 (9.4) | 0 (0.0) | 57 (89.1) | 9.4 | 98.4 |
| | Total | 488 | 89 (18.2) | 116 (23.8) | 226 (46.3) | 57 (11.7) | 23.8 | 35.5 |
| VitalDB | Adequate data | 618 | 182 (29.4) | 172 (27.8) | 264 (42.7) | 0 (0.0) | 27.8 | 27.8 |
| | Excluded | 1 | 0 (0.0) | 1 (100.0) | 0 (0.0) | 0 (0.0) | 100.0 | 100.0 |
| | Total | 619 | 182 (29.4) | 173 (27.9) | 264 (42.6) | 0 (0.0) | 27.9 | 27.9 |

**Table S11.10g.** Arterial-line cases, sensitivity rule (15 minutes or more).

| Cohort | Cases | n | Flagged, n (%) | Indeterminate, n (%) | Not flagged, n (%) | Not computable, n (%) | Indeterminate, % | Indeterminate or not computable, % |
|---|---|---|---|---|---|---|---|---|
| Confirmation cohort (MOVER) | Adequate data | 581 | 280 (48.2) | 50 (8.6) | 251 (43.2) | 0 (0.0) | 8.6 | 8.6 |
| | Excluded | 22 | 14 (63.6) | 4 (18.2) | 4 (18.2) | 0 (0.0) | 18.2 | 18.2 |
| | Total | 603 | 294 (48.8) | 54 (9.0) | 255 (42.3) | 0 (0.0) | 9.0 | 9.0 |
| Discovery cohort (MOVER) | Adequate data | 334 | 190 (56.9) | 33 (9.9) | 111 (33.2) | 0 (0.0) | 9.9 | 9.9 |
| | Excluded | 1 | 0 (0.0) | 0 (0.0) | 1 (100.0) | 0 (0.0) | 0.0 | 0.0 |
| | Total | 335 | 190 (56.7) | 33 (9.9) | 112 (33.4) | 0 (0.0) | 9.9 | 9.9 |
| VitalDB | Adequate data | 745 | 315 (42.3) | 110 (14.8) | 320 (43.0) | 0 (0.0) | 14.8 | 14.8 |
| | Excluded | 8 | 3 (37.5) | 2 (25.0) | 3 (37.5) | 0 (0.0) | 25.0 | 25.0 |
| | Total | 753 | 318 (42.2) | 112 (14.9) | 323 (42.9) | 0 (0.0) | 14.9 | 14.9 |

**Table S11.10h.** Other cases (fewer than 10 valid arterial records), sensitivity rule (15 minutes or more).

| Cohort | Cases | n | Flagged, n (%) | Indeterminate, n (%) | Not flagged, n (%) | Not computable, n (%) | Indeterminate, % | Indeterminate or not computable, % |
|---|---|---|---|---|---|---|---|---|
| Confirmation cohort (MOVER) | Adequate data | 1,195 | 276 (23.1) | 295 (24.7) | 624 (52.2) | 0 (0.0) | 24.7 | 24.7 |
| | Excluded | 212 | 3 (1.4) | 36 (17.0) | 1 (0.5) | 172 (81.1) | 17.0 | 98.1 |
| | Total | 1,407 | 279 (19.8) | 331 (23.5) | 625 (44.4) | 172 (12.2) | 23.5 | 35.7 |
| Discovery cohort (MOVER) | Adequate data | 424 | 99 (23.3) | 110 (25.9) | 215 (50.7) | 0 (0.0) | 25.9 | 25.9 |
| | Excluded | 64 | 1 (1.6) | 6 (9.4) | 0 (0.0) | 57 (89.1) | 9.4 | 98.4 |
| | Total | 488 | 100 (20.5) | 116 (23.8) | 215 (44.1) | 57 (11.7) | 23.8 | 35.5 |
| VitalDB | Adequate data | 618 | 194 (31.4) | 160 (25.9) | 264 (42.7) | 0 (0.0) | 25.9 | 25.9 |
| | Excluded | 1 | 0 (0.0) | 1 (100.0) | 0 (0.0) | 0 (0.0) | 100.0 | 100.0 |
| | Total | 619 | 194 (31.3) | 161 (26.0) | 264 (42.6) | 0 (0.0) | 26.0 | 26.0 |

*Denominators. Percentages in each row use all cases of that row, including those not computable. The adequate-data rows count operations or recordings retained at this step (MOVER: 1,776 and 758), before later exclusions that yielded the final cohorts (1,690 and 730), so their percentages differ slightly from those in Table 2. Among computable cases only, the indeterminate proportion in the Total rows of Table S11.10c was 376 of 1,838 (20.5%) in the confirmation cohort and 143 of 766 (18.7%) in the discovery cohort, 1.5 and 0.6 percentage points above the adequate-data rows (18.9% and 18.1%); in VitalDB it was 305 of 1,372 (22.2%).*

*Not computable is not a classification result. The classification of excluded cases shows only where they would fall if they were included; it does not represent their true exposure to hypotension.*

**Characteristics of excluded and included cases (confirmation cohort).** Variables are the non-outcome rows of Table 1 with the same definitions; comorbidities of the excluded operations were coded with the covariate functions of the confirmation-cohort selection, which read no outcome. ASA classes 3 and 4–5 are combined so that no count below 11 is shown. Values are n (%) or median (IQR); percentages use the non-missing values of each group. Standardized differences (excluded minus included) equal the difference in means divided by the pooled standard deviation for continuous variables, and the difference in proportions divided by $\sqrt{[(p_1(1 - p_1) + p_2(1 - p_2))/2]}$ for binary variables and each categorical level.

**Table S11.10i.** Confirmation cohort (MOVER): operations excluded at the blood-pressure step and patients of the final cohort.

| Characteristic | Excluded operations (n = 234) | Final cohort (n = 1,690) | Standardized difference, excluded minus included |
| --- | --- | --- | --- |
| Age, yr | 59 (47–69) | 60 (47–69) | 0.04 |
| Sex: Female | 122 (52.1) | 1,070 (63.3) | -0.23 |
| Sex: Male | 112 (47.9) | 620 (36.7) | 0.23 |
| ASA physical status: 1–2 | 50 (25.4); n = 197 | 591 (35.0) | -0.21 |
| ASA physical status: 3–5 | 147 (74.6); n = 197 | 1,099 (65.0) | 0.21 |
| Procedure group: Gastrointestinal | 102 (43.6) | 577 (34.1) | 0.19 |
| Procedure group: Colorectal | 71 (30.3) | 413 (24.4) | 0.13 |
| Procedure group: Urological | 61 (26.1) | 477 (28.2) | -0.05 |
| Procedure group: Hysterectomy | 44 (18.8) | 413 (24.4) | -0.14 |
| Procedure group: Exenteration, cytoreduction or HIPEC | 27 (11.5) | 223 (13.2) | -0.05 |
| Minimally invasive approach | 129 (55.1) | 933 (55.2) | 0.00 |
| Case duration, min | 286 (215–396); n = 188 | 289 (222–405) | -0.06 |
| Arterial line | 22 (34.9); n = 63 | 534 (31.6) | 0.07 |
| Cumulative minutes with MAP <65 mmHg (engine) | 1 (0–16); n = 63 | 7 (0–21) | -0.23 |
| More than 15 minutes with MAP <65 mmHg (engine) | 16 (25.4); n = 63 | 516 (30.5) | -0.11 |
| Hypertension | 53 (22.6) | 274 (16.2) | 0.16 |
| Diabetes | 28 (12.0) | 143 (8.5) | 0.12 |
| Chronic kidney disease | 23 (9.8) | 59 (3.5) | 0.26 |
| Anemia | 33 (14.1) | 228 (13.5) | 0.02 |

*The two groups differ in scope: the excluded group consists of operations at the blood-pressure step, before the dialysis exclusion and the first-operation-per-patient step, whereas the final cohort is the population of Table 1 (as in S3.2 for the discovery cohort). Arterial line and engine minutes are not available for excluded operations without a valid reading; where values are missing, the number of non-missing values is shown. The final-cohort column reproduces Table 1.*

The 9 excluded VitalDB cases are listed by number only; their characteristics were not compared. Supplement S3.2 compares the 65 operations excluded at this step in the discovery cohort with the analyzed operations.

*Post hoc descriptive analysis; exposure data and the non-outcome variables of Table 1 only; no outcome data were read.*

### S12. Reclassification and outcome: full results

#### S12.0 Summary across the three cohorts

Module L values are taken from S12.1 (tag v3-real-r1; unchanged by the S2.8 correction); crude risks are calculated from the event and patient counts for each group in S12.1. Descriptive; no P values. The analyses were prespecified in the confirmation cohort and post hoc in the discovery cohort and VitalDB. VitalDB standardized risks and odds ratios use complete cases (1,326 patients in the primary contrast and 725 in the secondary contrast). Of 1,363 VitalDB cases, 1,326 were included in the adjusted analysis. Thirteen lacked ASA class, and 24 others lacked chronic kidney disease or anemia data required by the complete-case filter, although neither variable was included in the regression model. Of 745 VitalDB arterial-line cases, 725 were included in the adjusted analysis. Seven lacked ASA class, and 13 others lacked data for the same two filter variables (chronic kidney disease or anemia), although neither was included in the regression model.

**Table S12.0a. Primary contrast: engine against specification (all patients).**

| | Confirmation cohort (MOVER) | Discovery cohort (MOVER) | VitalDB |
| --- | --- | --- | --- |
| Patients, n | 1,690 | 730 | 1,363 |
| Flagged under one rule only, n (engine only / specification only) | 46 (37 / 9) | 18 (12 / 6) | 31 (23 / 8) |
| Crude risk of O1, % (events/n): | 40.5 (194/479) | 32.0 (83/259) | 30.8 |

| | Confirmation cohort (MOVER) | Discovery cohort (MOVER) | VitalDB |
| --- | --- | --- | --- |
| concordantly flagged | | | (144/467) |
| Crude risk of O1, % (events/n): concordantly unflagged | 18.8 (219/1,165) | 21.0 (95/453) | 22.0 (190/865) |
| Standardized risk of O1, % (95% CI): concordantly flagged | 30.6 (26.9–34.5) | 24.8 (20.1–30.1) | 26.3 (22.5–30.1) |
| Standardized risk of O1, % (95% CI): concordantly unflagged | 22.4 (20.1–24.8) | 25.1 (21.2–29.4) | 24.8 (21.9–27.9) |
| OR of O1, engine flag (95% CI) | 1.54 (1.18–2.01) | 0.95 (0.63–1.45) | 1.13 (0.84–1.50) |
| OR of O1, specification flag (95% CI) | 1.71 (1.30–2.25) | 1.01 (0.66–1.56) | 1.06 (0.78–1.40) |
| Ratio of ORs, specification / engine (95% CI) | 1.11 (1.00–1.23) | 1.06 (0.91–1.23) | 0.94 (0.84–1.05) |
| Failed bootstrap resamples of 2,000 (risks / ORs) | 0 / 0 | 4 / 0 | 279 / 245 |

#### Table S12.0b. Secondary contrast: full resolution against five-minute medians at the first window start (arterial-line cases).

| | Confirmation cohort (MOVER) | Discovery cohort (MOVER) | VitalDB |
| --- | --- | --- | --- |
| Arterial-line patients, n | 534 | 320 | 745 |
| Flagged at full resolution only (lost the flag on aggregation), n (O1 events) | 65 (33) | 33 (<11) | 52 (11) |
| Flagged after aggregation only, n | 3 | 0 | 5 |
| Minutes below 65 mmHg at full resolution, median (IQR): concordantly unflagged | 4.0 (1.0–9.0) | 6.0 (2.0–9.0) | 6.0 (2.0–9.2) |
| Minutes below 65 mmHg at full resolution, median (IQR): lost the flag | 20.0 (18.0–26.0) | 21.0 (18.0–26.0) | 17.0 (16.0–19.0) |
| Minutes below 65 mmHg at full resolution, median (IQR): concordantly flagged | 48.0 (31.5–73.0) | 54.0 (36.8–85.2) | 35.0 (25.0–50.0) |
| Crude risk of O1, % (events/n): concordantly unflagged | 26.1 (74/283) | 28.1 (39/139) | 25.7 (115/447) |
| Crude risk of O1, % (events/n): lost the flag | 50.8 (33/65) | masked (<11/33) | 21.2 (11/52) |
| Crude risk of O1, % (events/n): concordantly flagged | masked (masked/183) | masked (masked/148) | 39.0 (94/241) |
| Standardized risk of O1, % (95% CI): concordantly unflagged | 31.9 (26.8–37.3) | 33.6 (25.5–41.9) | 29.0 (25.0–33.6) |
| Standardized risk of O1, % (95% CI): lost the flag | 46.5 (36.1–56.8) | not reported (fewer than 40 patients or 10 events) | 21.1 (10.8–32.4) |
| Standardized risk of O1, % (95% CI): concordantly flagged | 45.4 (38.9–52.4) | 33.0 (26.1–40.7) | 33.0 (27.3–39.1) |
| OR of O1, full-resolution flag (95% CI) | 2.05 (1.33–3.29) | 0.91 (0.49–1.61) | 1.09 (0.74–1.59) |
| OR of O1, aggregated flag (95% CI) | 1.71 (1.10–2.79) | 1.07 (0.61–1.86) | 1.32 (0.89–1.92) |

| | Confirmation cohort (MOVER) | Discovery cohort (MOVER) | VitalDB |
| --- | --- | --- | --- |
| Ratio of ORs, aggregated / full resolution (95% CI) | 0.83 (0.59–1.15) | 1.18 (0.78–1.72) | 1.21 (0.98–1.49) |
| Failed bootstrap resamples of 2,000 (risks / ORs) | 112 / 0 | 0 / 0 | 745 / 753 |

**Table S12.0c. For orientation: OR of O1 per 10 minutes below 65 mmHg (95% CI).**

| | Confirmation cohort (MOVER) | Discovery cohort (MOVER) | VitalDB |
| --- | --- | --- | --- |
| Adjusted | 1.12 (1.06–1.19); CH1, full covariate set (S10.2) | 1.10 (1.04–1.17); linear estimate of the discovery analysis (S3.1) | 1.05 (0.98–1.12), full model; 1.06 (0.99–1.13), common minimal model of the registered replication (S4, Table S4.0) |
| Without log case duration | — | 1.17 (1.10–1.23) (S4, Table S4.0, §2.6) | 1.15 (1.08–1.22) (S4, Table S4.0, §2.6) |

*Covariate sets differ between cohorts and between rows; the estimates in Table S12.0c come from different analyses and were not compared formally. In Tables S12.0a and S12.0b, a CI that includes the null is not evidence of no difference, and overlapping CIs do not indicate equal risks.*

#### S12.1 Module L results (v3-real-r1)

*Module L (protocol §6; no P values)*

Primary contrast: reference = engine combination (>15 minutes), comparison = specification combination; secondary contrast: reference = specification at full resolution, comparison = five-minute medians with start 0. Descriptive items by the four groups; standardized risks are reported only for groups reaching the threshold (≥40 patients and ≥10 events); the ORs of the two flags and their ratio by (paired) bootstrap. In MOVER tables, event counts below 11 are shown as <11. Where cohort totals would otherwise reveal such a count, a zero is also shown as <11, and event counts for the concordantly flagged group in the secondary contrast are masked (see the opening of this supplement).

Standardized risks are covariate-standardized averages of predicted risks across all patients with complete data in the contrast (all cases with a defined specification window for the engine-versus-specification contrast; arterial-line cases for the aggregation contrast). In each bootstrap resample, the model was refitted and predictions were averaged over the original sample's covariates, so the intervals reflect coefficient uncertainty, not sampling variation in the covariate distribution. A group's standardized risk is therefore not the risk of that group's own patients; crude risks are in Tables S12.0a and S12.0b.

Discovery cohort R0 (n = 730): primary contrast

#### Description of the four groups

| Group | n | Minutes <65 (reference rule) | Minutes <65 (comparison rule) | Minutes <55 (reference rule) | Uncovered minutes U (comparison rule) |
| --- | --- | --- | --- | --- | --- |
| Concordant not flagged | 453 | 4.0 (0.0–7.0) | 4.0 (0.0–7.0) | 0.0 (0.0–0.0) | 4.0 (1.0–11.0) |
| Concordant flagged | 259 | 40.0 (24.5–67.0) | 37.0 (24.0–64.0) | 5.0 (1.0–13.0) | 4.0 (0.0–9.0) |
| Flagged only under the reference rule | 12 | 19.5 (18.2–21.5) | 14.0 (12.0–15.0) | 9.5 (1.5–17.5) | 7.0 (1.8–17.8) |
| Flagged only under the comparison rule | 6 | 13.0 (11.5–13.8) | 24.0 (20.2–28.5) | 3.0 (2.2–3.8) | 1.0 (0.2–2.5) |

| Group | n | Lowest one-minute MAP (reference rule) | Episodes (reference rule) | Longest episode, min (reference rule) | Case duration, min | Proportion with arterial line | O1 risk (events / n) | O2 events | O3 events | O4 events |
|---|---|---|---|---|---|---|---|---|---|---|
| Concordant not flagged | 453 | 61.0 (56.0–66.0) | 1.0 (0.0–2.0) | 2.0 (0.0–4.0) | 291.0 (230.0–391.0) | 0.291 | 95 / 453 | 24 | 14 | 37 |
| Concordant flagged | 259 | 47.0 (34.0–53.0) | 11.0 (6.0–19.5) | 10.0 (7.0–17.0) | 473.0 (322.0–660.5) | 0.676 | 83 / 259 | 38 | 15 | 46 |
| Flagged only under the reference rule | 12 | 34.5 (22.8–53.5) | 3.0 (2.8–5.2) | 15.0 (9.0–16.2) | 353.0 (208.0–398.0) | 0.583 | <11 / 12 | <11 | 0 | <11 |
| Flagged only under the comparison rule | 6 | 40.0 (32.0–47.2) | 9.0 (7.2–10.0) | 4.0 (3.2–4.0) | 491.5 (336.0–654.5) | 1 | <11 / 6 | <11 | 0 | <11 |

### Standardized risks (g-computation)

| Group | n | Events | Method | Standardized risk | lo | hi | Reported | bootstrap_failed |
|---|---|---|---|---|---|---|---|---|
| Concordant not flagged | 453 | 95 | logistic | 0.251 | 0.212 | 0.294 | Reported | 4 |
| Concordant flagged | 259 | 83 | logistic | 0.248 | 0.201 | 0.301 | Reported | 4 |
| Flagged only under the reference rule | 12 | <11 | logistic | — | — | — | Fewer than 40 patients or fewer than 10 events; described only | 4 |
| Flagged only under the comparison rule | 6 | <11 | logistic | — | — | — | Fewer than 40 patients or fewer than 10 events; described only | 4 |

### ORs of the two flags and their ratio

| OR, reference flag | OR, reference flag, lower | OR, reference flag, upper | OR, comparison flag | OR, comparison flag, lower | OR, comparison flag, upper | Ratio of ORs | Ratio of ORs, lower | Ratio of ORs, upper | bootstrap_failed |
|---|---|---|---|---|---|---|---|---|---|
| 0.950 | 0.628 | 1.450 | 1.012 | 0.656 | 1.558 | 1.065 | 0.913 | 1.231 | 0 |

Discovery cohort R0 (n = 730): secondary contrast

#### Description of the four groups

| Group | n | Minutes <65 (reference rule) | Minutes <65 (comparison rule) | Minutes <55 (reference rule) | Uncovered minutes U (comparison rule) |
| --- | --- | --- | --- | --- | --- |
| Concordant not flagged | 139 | 6.0 (2.0–9.0) | 2.0 (0.0–5.0) | 0.0 (0.0–2.0) | 6.0 (3.0–10.0) |
| Concordant flagged | 148 | 54.0 (36.8–85.2) | 40.0 (25.0–68.8) | 7.5 (3.0–15.0) | 6.0 (3.0–10.0) |
| Flagged only under the reference rule | 33 | 21.0 (18.0–26.0) | 10.0 (6.0–13.0) | 3.0 (1.0–5.0) | 9.0 (5.0–55.0) |

| Group | n | Lowest one-minute MAP (reference rule) | Episodes (reference rule) | Longest episode, min (reference rule) | Case duration, min | Proportion with arterial line | O1 risk (events / n) | O2 events | O3 events | O4 events |
|---|---|---|---|---|---|---|---|---|---|---|
| Concordant not flagged | 139 | 55.0 (40.5–60.0) | 3.0 (1.0–5.0) | 3.0 (2.0–4.0) | 381.0 (277.0–510.5) | 1 | 39 / 139 | <11 | <11 | 13 |
| Concordant flagged | 148 | 42.0 (29.0–48.0) | 19.0 (13.0–29.0) | 9.0 (7.0–14.0) | 606.0 (467.5–696.2) | 1 | masked / 148 | 29 | <11 | masked |
| Flagged only under the reference rule | 33 | 44.0 (33.0–53.7) | 10.0 (7.0–14.0) | 6.0 (4.0–7.0) | 572.0 (358.0–722.0) | 1 | <11 / 33 | <11 | <11 | <11 |

### Standardized risks (g-computation)

| Group | n | Events | Method | Standardized risk | lo | hi | Reported | bootstrap_failed |
|---|---|---|---|---|---|---|---|---|
| Concordant not flagged | 139 | 39 | logistic | 0.336 | 0.255 | 0.419 | Reported | 0 |
| Concordant flagged | 148 | masked | logistic | 0.330 | 0.261 | 0.407 | Reported | 0 |
| Flagged only under the reference rule | 33 | <11 | logistic | — | — | — | Fewer than 40 patients or fewer than 10 events; described only | 0 |

### ORs of the two flags and their ratio

| OR, reference flag | OR, reference flag, lower | OR, reference flag, upper | OR, comparison flag | OR, comparison flag, lower | OR, comparison flag, upper | Ratio of ORs | Ratio of ORs, lower | Ratio of ORs, upper | bootstrap_failed |
|---|---|---|---|---|---|---|---|---|---|
| 0.911 | 0.492 | 1.608 | 1.072 | 0.608 | 1.858 | 1.176 | 0.778 | 1.720 | 0 |

#### Population C (n = 1,690): primary contrast

##### Description of the four groups

| Group | n | Minutes <65 (reference rule) | Minutes <65 (comparison rule) | Minutes <55 (reference rule) | Uncovered minutes U (comparison rule) |
| --- | --- | --- | --- | --- | --- |
| Concordant not flagged | 1,165 | 3.0 (0.0–7.0) | 3.0 (0.0–7.0) | 0.0 (0.0–0.0) | 4.0 (1.0–9.0) |
| Concordant flagged | 479 | 32.0 (23.0–52.0) | 30.0 (22.0–48.0) | 3.0 (0.0–9.0) | 4.0 (1.0–9.0) |
| Flagged only under the reference rule | 37 | 19.0 (17.0–23.0) | 13.0 (10.0–14.0) | 0.0 (0.0–11.0) | 11.0 (2.0–111.0) |
| Flagged only under the comparison rule | 9 | 14.0 (12.0–15.0) | 18.0 (17.0–19.0) | 1.0 (0.0–5.0) | 6.0 (1.0–8.0) |

| Group | n | Lowest one-minute MAP (reference rule) | Episodes (reference rule) | Longest episode, min (reference rule) | Case duration, min | Proportion with arterial line | O1 risk (events / n) | O2 events | O3 events | O4 events |
|---|---|---|---|---|---|---|---|---|---|---|
| Concordant not flagged | 1,165 | 63.0 (57.0–67.0) | 1.0 (0.0–2.0) | 2.0 (0.0–4.0) | 271.0 (209.0–349.0) | 0.233 | 219 / 1,165 | 29 | 16 | 44 |
| Concordant flagged | 479 | 50.0 (41.0–55.0) | 8.0 (5.0–14.0) | 10.0 (7.0–15.0) | 377.0 (261.0–526.5) | 0.499 | 194 / 479 | 40 | 13 | 49 |
| Flagged only under the reference rule | 37 | 56.0 (45.0–60.0) | 2.0 (2.0–3.0) | 15.0 (10.0–16.0) | 302.0 (231.0–442.0) | 0.405 | <11 / 37 | <11 | <11 | <11 |
| Flagged only under the comparison rule | 9 | 48.0 (43.0–56.0) | 5.0 (4.0–5.0) | 5.0 (4.0–6.0) | 318.0 (239.0–401.0) | 1 | <11 / 9 | <11 | <11 | <11 |

### Standardized risks (g-computation)

| Group | n | Events | Method | Standardized risk | lo | hi | Reported | bootstrap_failed |
|---|---|---|---|---|---|---|---|---|
| Concordant not flagged | 1,165 | 219 | logistic | 0.224 | 0.201 | 0.248 | Reported | 0 |
| Concordant flagged | 479 | 194 | logistic | 0.306 | 0.269 | 0.345 | Reported | 0 |
| Flagged only under the reference rule | 37 | <11 | logistic | — | — | — | Fewer than 40 patients or fewer than 10 events; described only | 0 |
| Flagged only under the comparison rule | 9 | <11 | logistic | — | — | — | Fewer than 40 patients or fewer than 10 events; described only | 0 |

### ORs of the two flags and their ratio

| OR, reference flag | OR, reference flag, lower | OR, reference flag, upper | OR, comparison flag | OR, comparison flag, lower | OR, comparison flag, upper | Ratio of ORs | Ratio of ORs, lower | Ratio of ORs, upper | bootstrap_failed |
|---|---|---|---|---|---|---|---|---|---|
| 1.542 | 1.175 | 2.011 | 1.714 | 1.300 | 2.248 | 1.112 | 1.004 | 1.231 | 0 |

Population C (n = 1,690): secondary contrast

#### Description of the four groups

| Group | n | Minutes <65 (reference rule) | Minutes <65 (comparison rule) | Minutes <55 (reference rule) | Uncovered minutes U (comparison rule) |
|---|---|---|---|---|---|
| Concordant not flagged | 283 | 4.0 (1.0–9.0) | 0.0 (0.0–5.0) | 0.0 (0.0–1.0) | 5.0 (2.0–9.0) |
| Concordant flagged | 183 | 48.0 (31.5–73.0) | 41.0 (25.0–61.0) | 6.0 (3.0–13.0) | 6.0 (3.0–11.0) |
| Flagged only under the reference rule | 65 | 20.0 (18.0–26.0) | 12.0 (10.0–14.0) | 3.0 (1.0–8.0) | 6.0 (2.0–10.0) |
| Flagged only under the comparison rule | 3 | 13.0 (11.0–13.5) | 17.0 (16.5–17.5) | 1.0 (0.5–2.5) | 5.0 (3.5–8.0) |

| Group | n | Lowest one-minute MAP (reference rule) | Episodes (reference rule) | Longest episode, min (reference rule) | Case duration, min | Proportion with arterial line | O1 risk (events / n) | O2 events | O3 events | O4 events |
|---|---|---|---|---|---|---|---|---|---|---|
| Concordant not flagged | 283 | 57.0 (44.5–63.0) | 2.0 (1.0–5.0) | 2.0 (1.0–4.0) | 354.0 (248.5–502.0) | 1 | 74 / 283 | 11 | <11 | 17 |
| Concordant flagged | 183 | 43.0 (32.0–50.5) | 17.0 (12.0–25.0) | 9.0 (6.0–13.0) | 507.0 (374.0–653.0) | 1 | masked / 183 | 26 | <11 | 28 |
| Flagged only under the reference rule | 65 | 46.0 (29.0–53.7) | 10.0 (7.0–14.0) | 5.0 (4.0–7.0) | 446.0 (322.0–637.0) | 1 | 33 / 65 | <11 | <11 | 11 |
| Flagged only under the comparison rule | 3 | 53.0 (53.0–55.5) | 6.0 (5.0–6.5) | 4.0 (3.5–4.0) | 180.0 (174.0–195.0) | 1 | <11 / 3 | 0 | 0 | 0 |

### Standardized risks (g-computation)

| Group | n | Events | Method | Standardized risk | lo | hi | Reported | bootstrap_failed |
|---|---|---|---|---|---|---|---|---|
| Concordant not flagged | 283 | 74 | logistic | 0.319 | 0.268 | 0.373 | Reported | 112 |
| Concordant flagged | 183 | masked | logistic | 0.454 | 0.389 | 0.524 | Reported | 112 |
| Flagged only under the reference rule | 65 | 33 | logistic | 0.465 | 0.361 | 0.568 | Reported | 112 |
| Flagged only under the comparison rule | 3 | <11 | logistic | — | — | — | Fewer than 40 patients or fewer than 10 events; described only | 112 |

### ORs of the two flags and their ratio

| OR, reference flag | OR, reference flag, lower | OR, reference flag, upper | OR, comparison flag | OR, comparison flag, lower | OR, comparison flag, upper | Ratio of ORs | Ratio of ORs, lower | Ratio of ORs, upper | bootstrap_failed |
|---|---|---|---|---|---|---|---|---|---|
| 2.051 | 1.331 | 3.292 | 1.712 | 1.099 | 2.785 | 0.835 | 0.591 | 1.154 | 0 |

#### VitalDB (n = 1,363): primary contrast

##### Description of the four groups

| Group | n | Minutes <65 (reference rule) | Minutes <65 (comparison rule) | Minutes <55 (reference rule) | Uncovered minutes U (comparison rule) |
| --- | --- | --- | --- | --- | --- |
| Concordant not flagged | 865 | 5.0 (1.0–9.0) | 5.0 (1.0–9.0) | 0.0 (0.0–1.0) | 6.2 (5.3–8.5) |
| Concordant flagged | 467 | 28.0 (21.0–43.0) | 28.0 (21.0–42.0) | 3.0 (1.0–7.0) | 5.9 (5.3–7.8) |
| Flagged only under the reference rule | 23 | 17.0 (16.0–19.5) | 14.0 (11.5–15.0) | 4.0 (1.0–10.8) | 5.6 (4.6–8.7) |
| Flagged only under the comparison rule | 8 | 14.5 (13.8–15.0) | 17.0 (16.0–17.2) | 2.5 (0.8–3.5) | 6.0 (3.8–8.1) |

| Group | n | Lowest one-minute MAP (reference rule) | Episodes (reference rule) | Longest episode, min (reference rule) | Case duration, min | Proportion with arterial line | O1 risk (events / n) | O2 events | O3 events | O4 events |
|---|---|---|---|---|---|---|---|---|---|---|
| Concordant not flagged | 865 | 58.0 (48.5–64.0) | 2.0 (1.0–3.0) | 3.0 (1.0–5.0) | 226.0 (160.0–284.0) | 0.502 | 190 / 865 | — | — | — |
| Concordant flagged | 467 | 49.0 (30.8–54.0) | 6.0 (4.0–9.0) | 11.0 (8.0–15.0) | 275.0 (210.0–335.0) | 0.610 | 144 / 467 | — | — | — |
| Flagged only under the reference rule | 23 | 30.0 (24.8–53.8) | 4.0 (3.0–5.0) | 10.0 (6.0–12.0) | 260.0 (214.5–328.5) | 0.783 | 9 / 23 | — | — | — |
| Flagged only under the comparison rule | 8 | 52.0 (41.0–53.8) | 3.5 (2.8–4.2) | 8.0 (5.8–8.2) | 233.5 (212.0–304.8) | 1 | 2 / 8 | — | — | — |

### Standardized risks (g-computation)

| Group | n | Events | Method | Standardized risk | lo | hi | Reported | bootstrap_failed |
|---|---|---|---|---|---|---|---|---|
| Concordant not flagged | 844 | 187 | logistic | 0.248 | 0.219 | 0.279 | Reported | 279 |
| Concordant flagged | 452 | 141 | logistic | 0.263 | 0.225 | 0.301 | Reported | 279 |
| Flagged only under the reference rule | 22 | 9 | logistic | — | — | — | Fewer than 40 patients or fewer than 10 events; described only | 279 |
| Flagged only under the comparison rule | 8 | 2 | logistic | — | — | — | Fewer than 40 patients or fewer than 10 events; described only | 279 |

### ORs of the two flags and their ratio

| OR, reference flag | OR, reference flag, lower | OR, reference flag, upper | OR, comparison flag | OR, comparison flag, lower | OR, comparison flag, upper | Ratio of ORs | Ratio of ORs, lower | Ratio of ORs, upper | bootstrap_failed |
|---|---|---|---|---|---|---|---|---|---|
| 1.126 | 0.836 | 1.496 | 1.060 | 0.778 | 1.399 | 0.941 | 0.839 | 1.050 | 245 |

VitalDB (n = 1,363): secondary contrast

#### Description of the four groups

| Group | n | Minutes <65 (reference rule) | Minutes <65 (comparison rule) | Minutes <55 (reference rule) | Uncovered minutes U (comparison rule) |
|---|---|---|---|---|---|
| Concordant not flagged | 447 | 6.0 (2.0–9.2) | 5.0 (0.0–6.0) | 0.9 (0.0–2.0) | 9.5 (8.0–11.1) |
| Concordant flagged | 241 | 35.0 (25.0–50.0) | 32.0 (24.0–49.0) | 4.0 (2.0–9.0) | 9.5 (8.2–11.2) |
| Flagged only under the reference rule | 52 | 17.0 (16.0–19.0) | 14.0 (10.0–15.0) | 3.0 (1.0–4.4) | 10.1 (8.5–11.5) |
| Flagged only under the comparison rule | 5 | 14.0 (12.0–14.0) | 16.0 (16.0–16.0) | 0.0 (0.0–1.0) | 10.3 (7.8–12.5) |

| Group | n | Lowest one-minute MAP (reference rule) | Episodes (reference rule) | Longest episode, min (reference rule) | Case duration, min | Proportion with arterial line | O1 risk (events / n) | O2 events | O3 events | O4 events |
| --- | --- | --- | --- | --- | --- | --- | --- | --- | --- | --- |
| Concordant not flagged | 447 | 54.5 (30.0–61.0) | 2.0 (1.0–4.0) | 3.0 (1.5–5.0) | 260.0 (205.5–310.0) | 1 | 115 / 447 | — | — | — |
| Concordant flagged | 241 | 45.0 (26.5–52.0) | 8.0 (5.0–12.0) | 11.0 (8.0–16.0) | 305.0 (244.0–365.0) | 1 | 94 / 241 | — | — | — |
| Flagged only under the reference rule | 52 | 47.0 (26.8–54.0) | 5.0 (4.0–7.0) | 6.5 (5.0–9.0) | 298.0 (232.5–341.2) | 1 | 11 / 52 | — | — | — |
| Flagged only under the comparison rule | 5 | 57.0 (54.0–57.0) | 4.0 (3.0–4.0) | 6.0 (5.0–7.0) | 270.0 (248.0–330.0) | 1 | 2 / 5 | — | — | — |

#### Standardized risks (g-computation)

| Group | n | Events | Method | Standardized risk | lo | hi | Reported | bootstrap_failed |
| --- | --- | --- | --- | --- | --- | --- | --- | --- |
| Concordant not flagged | 437 | 113 | logistic | 0.290 | 0.250 | 0.336 | Reported | 745 |
| Concordant flagged | 231 | 91 | logistic | 0.330 | 0.273 | 0.391 | Reported | 745 |
| Flagged only under the reference rule | 52 | 11 | logistic | 0.211 | 0.108 | 0.324 | Reported | 745 |
| Flagged only under the comparison rule | 5 | 2 | logistic | — | — | — | Fewer than 40 patients or fewer than 10 events; described only | 745 |

#### ORs of the two flags and their ratio

| OR, reference flag | OR, reference flag, lower | OR, reference flag, upper | OR, comparison flag | OR, comparison flag, lower | OR, comparison flag, upper | Ratio of ORs | Ratio of ORs, lower | Ratio of ORs, upper | bootstrap_failed |
| --- | --- | --- | --- | --- | --- | --- | --- | --- | --- |
| 1.088 | 0.738 | 1.591 | 1.318 | 0.886 | 1.922 | 1.211 | 0.976 | 1.494 | 753 |

**Figure S12.1a.** Shown as Figure 3 of the main text (six panels).

#### S12.2 Diagnosis of bootstrap failures (U29c, post hoc; tags u29c-plan-r1 and u29c-diag-r1)

Post hoc diagnosis (U29c; tags u29c-plan-r1 and u29c-diag-r1); the registered results are unchanged. Rerunning with the same seed and 2,000 resamples reproduced identical failure counts, point estimates and CIs for all four items. In VitalDB, the ASA 4-5 level was absent from every failed resample (four-group model: 278 failed and 0 successful resamples; flag models: 245 and 0), and the Firth fit then failed. Using maxit = 200 to refit resamples in which Firth reached maxit left the results unchanged. The two post hoc bootstrap methods of S12.4 moved interval limits by at most 0.9 percentage points.

Full text: Supplementary File 2, A12.18.

### S12.3 Direct count of ASA physical status 4–5 among VitalDB complete cases

**ASA physical status 4–5 among VitalDB complete cases (direct count from covariates; no outcome read; U25c).**

| Contrast | Complete cases | ASA 4–5, n (direct count) | Inferred by U29c from the failure proportion ($e^{-k}$) | Agreement | Expected proportion of resamples without any ASA 4–5 case, $(1 - k/n)^n$ | Observed in U29c (four-group model) |
| --- | --- | --- | --- | --- | --- | --- |
| Primary (all complete cases) | 1,326 | 2 | about 2 (279 / 2,000 = 0.140) | agrees | 0.135 (270 of 2,000) | 278 of 2,000 |
| Secondary (arterial-line complete cases) | 725 | 1 | about 1 (753 / 2,000 = 0.376) | agrees | 0.368 (735 of 2,000) | 739 of 2,000 |

#### S12.4 Sensitivity of the bootstrap intervals (post hoc)

**Module L: sensitivity of the bootstrap intervals (U29d, post hoc; plan, public code repository: protocol/U29d_plan.md, tag u29d-plan-r1).** The registered results are unchanged; tag v3-real-r1 remains authoritative. Only the confirmation-cohort analysis was prespecified in the registered protocol; the discovery-cohort and VitalDB analyses in Module L were post hoc.

Method A: fractional-random-weight bootstrap (weights $n \times \text{Dirichlet}(1, \ldots, 1)$; 2,000 replicates; same models, same seeds). Method B (VitalDB only): ASA collapsed to 1–2 and 3–5, ordinary bootstrap (2,000 replicates, same seeds); point estimates differ from the original estimates because the model differs. Differences are method minus original, in percentage points for risks and in OR units for odds ratios; no equivalence margin is used. Failures are counts of resamples (out of 2,000), not patients.

##### Confirmation cohort (population C), primary contrast

| Group | Original analysis: risk, % (95% CI); failures | Method A: 95% CI; failures | A minus original, lower / upper (pp) |
| --- | --- | --- | --- |
| Concordant not flagged (n = 1,165, events 219) | 22.4 (20.1–24.8); 0 | 19.9–25.0; 0 | -0.2 / +0.2 |
| Concordant flagged (n = 479, events 194) | 30.6 (26.9–34.5); 0 | 26.9–34.5; 0 | +0.0 / +0.0 |
| Flagged only under the reference rule (n = 37, events <11) | not reported (<40 patients or <10 events); 0 | —; 0 | — |
| Flagged only under the comparison rule (n = 9, events <11) | not reported (<40 patients or <10 events); 0 | —; 0 | — |

| Quantity | Original analysis: OR (95% CI); failures | Method A: 95% CI; failures | A minus original, lower / upper |
| --- | --- | --- | --- |
| OR, reference flag | 1.54 (1.18–2.01); 0 | 1.18–2.01; 0 | +0.01 / +0.00 |
| OR, comparison flag | 1.71 (1.30–2.25); 0 | 1.33–2.24; 0 | +0.03 / -0.01 |
| Ratio of ORs (comparison / reference) | 1.11 (1.00–1.23); 0 | 1.01–1.24; 0 | +0.01 / +0.01 |

*GLM warnings about non-integer successes under fractional weights (expected; not failures): 2,000 fits for the standardized risks and 4,000 fits for the flag ORs.*

##### Confirmation cohort (population C), secondary contrast

| Group | Original analysis: risk, % (95% CI); failures | Method A: 95% CI; failures | A minus original, lower / upper (pp) |
| --- | --- | --- | --- |
| Concordant not flagged (n = 283, events 74) | 31.9 (26.8–37.3); 112 | 26.5–37.6; 0 | -0.3 / +0.3 |
| Concordant flagged (n = 183, events masked) | 45.4 (38.9–52.4); 112 | 38.9–52.8; 0 | -0.0 / +0.4 |
| Flagged only under the reference rule (n = 65, events 33) | 46.5 (36.1–56.8); 112 | 35.7–57.4; 0 | -0.4 / +0.6 |
| Flagged only under the comparison rule (n = 3, events <11) | not reported (<40 patients or <10 events); 112 | —; 0 | — |

| Quantity | Original analysis: OR (95% CI); failures | Method A: 95% CI; failures | A minus original, lower / upper |
| --- | --- | --- | --- |
| OR, reference flag | 2.05 (1.33–3.29); 0 | 1.37–3.22; 0 | +0.04 / -0.08 |
| OR, comparison flag | 1.71 (1.10–2.79); 0 | 1.13–2.69; 0 | +0.03 / -0.09 |
| Ratio of ORs (comparison / reference) | 0.83 (0.59–1.15); 0 | 0.60–1.13; 0 | +0.01 / -0.02 |

*GLM warnings about non-integer successes under fractional weights (expected; not failures): 2,000 fits for the standardized risks and 4,000 fits for the flag ORs.*

#### Discovery cohort (R0), primary contrast

| Group | Original analysis: risk, % (95% CI); failures | Method A: 95% CI; failures | A minus original, lower / upper (pp) |
| --- | --- | --- | --- |
| Concordant not flagged (n = 453, events 95) | 25.1 (21.2–29.4); 4 | 21.1–29.7; 1 | -0.2 / +0.4 |
| Concordant flagged (n = 259, events 83) | 24.8 (20.1–30.1); 4 | 19.8–30.0; 1 | -0.3 / -0.1 |
| Flagged only under the reference rule (n = 12, events <11) | not reported (<40 patients or <10 events); 4 | —; 1 | — |
| Flagged only under the comparison rule (n = 6, events <11) | not reported (<40 patients or <10 events); 4 | —; 1 | — |

| Quantity | Original analysis: OR (95% CI); failures | Method A: 95% CI; failures | A minus original, lower / upper |
| --- | --- | --- | --- |
| OR, reference flag | 0.95 (0.63–1.45); 0 | 0.61–1.42; 0 | -0.01 / -0.03 |
| OR, comparison flag | 1.01 (0.66–1.56); 0 | 0.65–1.55; 0 | -0.00 / -0.01 |
| Ratio of ORs (comparison / reference) | 1.06 (0.91–1.23); 0 | 0.92–1.23; 0 | +0.01 / -0.00 |

*GLM warnings about non-integer successes under fractional weights (expected; not failures): 2,000 fits for the standardized risks and 4,000 fits for the flag ORs.*

#### Discovery cohort (R0), secondary contrast

| Group | Original analysis: risk, % (95% CI); failures | Method A: 95% CI; failures | A minus original, lower / upper (pp) |
| --- | --- | --- | --- |
| Concordant not flagged (n = 139, events 39) | 33.6 (25.5–41.9); 0 | 25.7–42.4; 0 | +0.2 / +0.5 |
| Concordant flagged (n = 148, events masked) | 33.0 (26.1–40.7); 0 | 26.2–40.7; 0 | +0.2 / +0.0 |
| Flagged only under the reference rule (n = 33, events <11) | not reported (<40 patients or <10 events); 0 | —; 0 | — |

| Quantity | Original analysis: OR (95% CI); failures | Method A: 95% CI; failures | A minus original, lower / upper |
| --- | --- | --- | --- |
| OR, reference flag | 0.91 (0.49–1.61); 0 | 0.53–1.59; 0 | +0.04 / -0.02 |
| OR, comparison flag | 1.07 (0.61–1.86); 0 | 0.63–1.80; 0 | +0.02 / -0.06 |
| Ratio of ORs (comparison / reference) | 1.18 (0.78–1.72); 0 | 0.79–1.72; 0 | +0.01 / +0.00 |

*GLM warnings about non-integer successes under fractional weights (expected; not failures): 2,000 fits for the standardized risks and 4,000 fits for the flag ORs.*

#### VitalDB, primary contrast

| Group | Original analysis: risk, % (95% CI); failures | Method A: 95% CI; failures | Method B: risk, % (95% CI); failures | A minus original, lower / upper (pp) | B minus original, lower / upper (pp) |
| --- | --- | --- | --- | --- | --- |
| Concordant not flagged (n = 844, events 187) | 24.8 (21.9–27.9); 279 | 21.9–27.8; 0 | 24.8 (21.9–27.9); 1 | -0.0 / -0.1 | +0.0 / +0.0 |
| Concordant flagged (n = 452, events 141) | 26.3 (22.5–30.1); 279 | 22.4–30.3; 0 | 26.3 (22.4–30.1); 1 | -0.1 / +0.2 | -0.1 / -0.1 |
| Flagged only under the reference rule (n = 22, events 9) | not reported (<40 patients or <10 events); 279 | —; 0 | not reported; 1 | — | — |
| Flagged only under the comparison rule (n = 8, events 2) | not reported (<40 patients or <10 events); 279 | —; 0 | not reported; 1 | — | — |

| Quantity | Original analysis: OR (95% CI); failures | Method A: 95% CI; failures | Method B: OR (95% CI); failures | A minus original, lower / upper | B minus original, lower / upper |
| --- | --- | --- | --- | --- | --- |
| OR, reference flag | 1.13 (0.84–1.50); 245 | 0.85–1.51; 0 | 1.12 (0.84–1.50); 0 | +0.01 / +0.02 | +0.00 / +0.00 |
| OR, comparison flag | 1.06 (0.78–1.40); 245 | 0.79–1.41; 0 | 1.06 (0.78–1.39); 0 | +0.01 / +0.01 | +0.01 / -0.01 |

| Quantity | Original analysis: OR (95% CI); failures | Method A: 95% CI; failures | Method B: OR (95% CI); failures | A minus original, lower / upper | B minus original, lower / upper |
| --- | --- | --- | --- | --- | --- |
| Ratio of ORs (comparison / reference) | 0.94 (0.84–1.05); 245 | 0.84–1.04; 0 | 0.94 (0.84–1.05); 0 | -0.00 / -0.01 | -0.00 / +0.00 |

*GLM warnings about non-integer successes under fractional weights (expected; not failures): 2,000 fits for the standardized risks and 4,000 fits for the flag ORs.*

#### VitalDB, secondary contrast

| Group | Original analysis: risk, % (95% CI); failures | Method A: 95% CI; failures | Method B: risk, % (95% CI); failures | A minus original, lower / upper (pp) | B minus original, lower / upper (pp) |
| --- | --- | --- | --- | --- | --- |
| Concordant not flagged (n = 437, events 113) | 29.0 (25.0–33.6); 745 | 24.7–33.7; 0 | 29.0 (24.9–33.4); 9 | -0.2 / +0.1 | -0.1 / -0.2 |
| Concordant flagged (n = 231, events 91) | 33.0 (27.3–39.1); 745 | 27.4–38.7; 0 | 33.1 (27.3–39.4); 9 | +0.2 / -0.4 | +0.0 / +0.3 |
| Flagged only under the reference rule (n = 52, events 11) | 21.1 (10.8–32.4); 745 | 11.7–32.8; 0 | 21.2 (11.3–32.1); 9 | +0.9 / +0.5 | +0.5 / -0.3 |
| Flagged only under the comparison rule (n = 5, events 2) | not reported (<40 patients or <10 events); 745 | —; 0 | not reported; 9 | — | — |

| Quantity | Original analysis: OR (95% CI); failures | Method A: 95% CI; failures | Method B: OR (95% CI); failures | A minus original, lower / upper | B minus original, lower / upper |
| --- | --- | --- | --- | --- | --- |
| OR, reference flag | 1.09 (0.74–1.59); 753 | 0.75–1.58; 0 | 1.09 (0.74–1.59); 0 | +0.01 / -0.01 | +0.00 / +0.00 |
| OR, comparison flag | 1.32 (0.89–1.92); 753 | 0.90–1.92; 0 | 1.32 (0.90–1.92); 0 | +0.01 / -0.01 | +0.02 / +0.00 |
| Ratio of ORs (comparison / reference) | 1.21 (0.98–1.49); 753 | 0.99–1.49; 0 | 1.21 (0.98–1.51); 0 | +0.01 / -0.00 | +0.00 / +0.02 |

*GLM warnings about non-integer successes under fractional weights (expected; not failures): 2,000 fits for the standardized risks and 4,000 fits for the flag ORs.*

#### Method A: fits that did not pass logistic regression, or failed (reasons classified as in U29c).

| Contrast | Reason for Firth | Result | Fits |
| --- | --- | --- | --- |

| Contrast | Reason for Firth | Result | Fits |
| --- | --- | --- | --- |
| Confirmation cohort (population C), primary contrast | logistic regression not passed (stability check failed)→ Firth | fitted | 32 |
| Confirmation cohort (population C), secondary contrast | logistic regression not passed (stability check failed)→ Firth | fitted | 108 |
| Discovery cohort (R0), primary contrast | logistic regression not passed (stability check failed)→ Firth | fitted | 102 |
| Discovery cohort (R0), primary contrast | logistic regression not passed (stability check failed)→ Firth | Firth did not meet the convergence criteria (lconv, gconv, xconv, maxit) | 1 |
| VitalDB, primary contrast | logistic regression not passed (stability check failed)→ Firth | fitted | 75 |
