## Supplementary File 2 for "How computation rules and record coverage affect a 15-minute quality indicator for intraoperative hypotension: a retrospective cohort study in two perioperative databases"

### Supplementary File 2: online archive

Full deviation log, verbatim historical text and internal reports.

This file accompanies the article "How computation rules and record coverage affect a 15-minute quality indicator for intraoperative hypotension: a retrospective cohort study in two perioperative databases" as Supplementary File 2. It holds the records that the main text and the Supplementary Digital Content (S1–S12) summarize: maps of earlier section numbers (A1); the complete deviation log (A2); the text of the earlier report of the discovery cohort (A3); the language of internal reports and the study history up to draft v3a (A4); pointers to the reports of the confirmation analyses (U29), the post-registration checks (U29b) and the diagnosis of bootstrap failures (U29c) (A5); the sensitivity analysis of the bootstrap intervals (U29d) (A6); a summary of the run and retry records (A7); the post hoc analyses U30 and U32–U35, the exploratory scenario U31F and the check of public material for VitalDB case-level information (A8); local data-protection and identifier checks (A9); the license texts of the two databases as read on 24 October 2026 (A10); a summary of author verification of implementation details (A11); subsections moved from the Supplementary Digital Content (A12); further tables and records of the record-masking stress test (A13); and a summary of AI-assisted tool use (A14).

Draft labels such as v4, v8b or r34 name successive internal drafts; Supplement S2.2 lists the repository tags of the main drafts. In every section, including the historical records and the reproduced appendix of the registered protocol (A12.16), MOVER counts of patients or events from 1 to 10 that describe outcomes or patient characteristics are shown as <11 (in running text, "fewer than 11"). So that no such count can be calculated from other published numbers, a count, percentage or standardized difference from which a masked count could be calculated is shown as "masked" (in running text, "[masked]"), and numbers of survivors are given as a range (for example 720–729). Counts of indicator classifications, counts in the cohort flow (Figure 1 of the main text) and VitalDB counts are exact. Apart from this masking, text retained verbatim is unchanged except where square brackets mark an omission or a note, and in local file paths the user name, folder names and session-file names are replaced by placeholders in angle brackets.

Section, table and figure numbers inside this file are those of draft v4 (24 October 2026), in which these texts were last assembled. The map in A1 converts them to the numbering of Supplementary Digital Content (S1–S12).

Sections written as a record of their time are marked "Historical record" after the heading; their text, including statements about work that was then planned, is retained verbatim.

Sections A8–A10, added for draft v6 (25 October 2026), use the numbering of Supplementary Digital Content (S1–S12) of draft v6.

Sections A8.3–A8.7, added for draft v7 (25 October 2026), use the numbering of Supplementary Digital Content (S1–S12) of draft v7.

Section A12, added for draft v8b (27 October 2026), keeps the section, table and figure numbers of Supplementary Digital Content (S1–S12) of draft v8.

Section A13, added for draft v9 (1 November 2026), uses the numbering of Supplementary Digital Content (S1–S12) of draft v9.

### A1. Numbering maps

**Draft v4 to Supplementary Digital Content (S1–S12) (draft v5).** Sections, subsections, tables and figures; entries moved to this file are marked Supplementary File 2. Table S3.1a–c of draft v5 are Tables S4.2a–c of draft v4, reproduced from S4.2 (whose text is in A3).

| Draft v4 | Draft v5 |
| --- | --- |
| S1 | Supplementary File 2 |
| S1.1 | Supplementary File 2 |
| S1.2 | Supplementary File 2 |
| S2 | S1 |
| S3 | S2 |
| S3.1 | S2.1 |
| S3.2 | S2.2 |
| S3.3 | S2.3 |
| S3.4 | S2.4 |

| Draft v4 | Draft v5 |
| --- | --- |
| S3.5 | S2.5 |
| S3.6 | Supplementary File 2 |
| S3.7 | Supplementary File 2 |
| S4 | S3 |
| S4.1 | Supplementary File 2 |
| S4.2 | Supplementary File 2 |
| S4.2a | S3.1a |
| S4.2b | S3.1b |
| S4.2c | S3.1c |
| S4.3 | S3.2 |
| S4.3a | S3.2a |
| S4.4 | S3.3 |
| S4.4a | S3.3a |
| S4.4b | S3.3b |
| S4.5 | S3.4 |
| S4.6 | S3.5 |
| S4.7 | S3.6 |
| S4.8 | S3.7 |
| S4.8a | S3.7a |
| S4.8b | S3.7b |
| S4.8c | S3.7c |
| S4.8d | S3.7d |
| S4.8e | S3.7e |
| S4.8f | S3.7f |
| S4.8g | S3.7g |
| S4.8h | S3.7h |
| S4.8i | S3.7i |
| S5 | S4 |
| S5.1 | S4.1 |
| S5.2 | S4.2 |
| S5.3 | S4.3 |
| S5.3a | S4.3a |
| S5.4 | S4.4 |
| S5.4a | S4.4a |
| S5.4b | S4.4b |
| S5.4c | S4.4c |
| S5.4d | S4.4d |
| S5.5 | S4.5 |
| S5.5a | S4.5a |
| S5.5b | S4.5b |
| S5.5c | S4.5c |
| S5.5d | S4.5d |
| S5.5e | S4.5e |
| S5.5f | S4.5f |
| S5.5g | S4.5g |
| S5.5h | S4.5h |
| S5.5i | S4.5i |

| Draft v4 | Draft v5 |
| --- | --- |
| S5.5j | S4.5j |
| S5.5k | S4.5k |
| S5.5l | S4.5l |
| S5.5m | S4.5m |
| S5.5n | S4.5n |
| S5.5o | S4.5o |
| S5.5p | S4.5p |
| S5.5q | S4.5q |
| S5.5r | S4.5r |
| S5.5s | S4.5s |
| S5.6 | S4.6 |
| S5.6a | S4.6a |
| S5.6b | S4.6b |
| S5.6c | S4.6c |
| S6 | S5 |
| S6.1 | S5.1 |
| S6.1a | S5.1a |
| S6.1b | S5.1b |
| S6.1c | S5.1c |
| S6.1d | S5.1d |
| S6.1e | S5.1e |
| S6.2 | S5.2 |
| S6.2a | S5.2a |
| S6.2b | S5.2b |
| S6.2c | S5.2c |
| S6.2d | S5.2d |
| S6.2e | S5.2e |
| S6.2f | S5.2f |
| S6.2g | S5.2g |
| S6.3 | S5.3 |
| S6.3a | S5.3a |
| S6.3b | S5.3b |
| S6.3c | S5.3c |
| S6.3d | S5.3d |
| S6.3e | S5.3e |
| S6.3f | S5.3f |
| S6.4 | S5.4 |
| S6.4a | S5.4a |
| S6.4b | S5.4b |
| S6.4c | S5.4c |
| S6.4d | S5.4d |
| S6.4e | S5.4e |
| S6.4f | S5.4f |
| S6.5 | S5.5 |
| S6.5a | S5.5a |
| S6.5b | S5.5b |
| S6.5c | S5.5c |

| Draft v4 | Draft v5 |
| --- | --- |
| S6.5d | S5.5d |
| S7 | S10 |
| S8 | S11 |
| S8.1 | S11.1 |
| S8.2 | S11.2 |
| S9 | S12 |
| S9.1 | S12.1 |
| S9.2 | S12.2 |
| S9.3 | S12.3 |
| S10 | S9 |
| S11 | S6 |
| S11.1 | S6.1 |
| S11.2 | S6.2 |
| S12 | S8 |
| S12.1 | S8.1 |
| S12.2 | S8.2 |
| S12.3 | S8.3 |
| S12.4 | S8.4 |
| S12.5 | S8.5 |
| S12.6 | S8.6 |
| S13 | S8.7 |
| S14 | S8.8 |

**Draft v3a to draft v4** (the map at the end of draft v4, reproduced unchanged).

| Kind | Draft v3a | Draft v4 |
| --- | --- | --- |
| section | S1 | S1 |
| section | S2 | S2 |
| section | S3 | S4.3 |
| section | S4 | S4.4 |
| section | S5 | S4.5 |
| section | S6 | S4.6 |
| section | S7 | S12 |
| section | S8 | S13 |
| section | S9 | S14 |
| section | S10 | S4.7 |
| section | S11 | S5.1 |
| section | S12 | S3 |
| section | S13 | S5.2 |
| section | S14 | S5.3 |
| section | S15 | S5.4 |
| section | S16 | S5.5 |
| section | S17 | S6.1 |
| section | S18 | S6.2 |
| section | S19 | S6.3 |
| section | S20 | S6.4 |
| section | S21 | S6.5 |

| Kind | Draft v3a | Draft v4 |
| --- | --- | --- |
| section | S22 | S11.1 |
| section | S23 | S11.2 |
| section | Methods (Study population to Missing data and software) | S4.1 |
| section | Results | S4.2 |
| table | main Table 2 | Table S4.2a |
| table | main Table 3 | Table S4.2b |
| table | main Table 4 | Table S4.2c |
| table | Table S4a | Table S4.4a |
| table | Table S4b | Table S4.4b |
| table | Table S5 | Table S5.3a |
| table | Table S6 | Table S5.4a |
| table | Table S6a | Table S5.4b |
| table | Table S6b | Table S5.4c |
| table | Table S6c | Table S5.4d |
| table | Table S7 | Table S5.5a |
| table | Table S8 | Table S5.5b |
| table | Table S8a | Table S5.5c |
| table | Table S8b | Table S5.5d |
| table | Table S8c | Table S5.5e |
| table | Table S8d | Table S5.5f |
| table | Table S8e | Table S5.5g |
| table | Table S9 | Table S5.5h |
| table | Table S9a | Table S5.5i |
| table | Table S9b | Table S5.5j |
| table | Table S9c | Table S5.5k |
| table | Table S9d | Table S5.5l |
| table | Table S9e | Table S5.5m |
| table | Table S9f | Table S5.5n |
| table | Table S10 | Table S5.5o |
| table | Table S10a | Table S5.5p |
| table | Table S10b | Table S5.5q |
| table | Table S10c | Table S5.5r |
| table | Table S11 | Table S5.5s |
| table | Table S17a | Table S6.1a |
| table | Table S17b | Table S6.1b |
| table | Table S17c | Table S6.1c |
| table | Table S17d | Table S6.1d |
| table | Table S17e | Table S6.1e |
| table | Table S18a | Table S6.2a |
| table | Table S18b | Table S6.2b |
| table | Table S18c | Table S6.2c |
| table | Table S18d | Table S6.2d |
| table | Table S18e | Table S6.2e |
| table | Table S18f | Table S6.2f |
| table | Table S18g | Table S6.2g |
| table | Table S19a | Table S6.3a |
| table | Table S19b | Table S6.3b |

| Kind | Draft v3a | Draft v4 |
| --- | --- | --- |
| table | Table S19c | Table S6.3c |
| table | Table S19d | Table S6.3d |
| table | Table S19e | Table S6.3e |
| table | Table S19f | Table S6.3f |
| table | Table S20a | Table S6.4a |
| table | Table S20b | Table S6.4b |
| table | Table S20c | Table S6.4c |
| table | Table S20d | Table S6.4d |
| table | Table S20e | Table S6.4e |
| table | Table S20f | Table S6.4f |
| table | Table S21a | Table S6.5a |
| table | Table S21b | Table S6.5b |
| table | Table S21c | Table S6.5c |
| table | Table S21d | Table S6.5d |
| table | Table S3 | Table S4.3a |
| figure | main Figure 2 | Figure S4.8a |
| figure | main Figure 3 | Figure S4.8b |
| figure | main Figure 4 | Figure S4.8c |
| figure | main Figure 5 | Figure S4.8d |
| figure | Figure S1 | Figure S4.8e |
| figure | Figure S2 | Figure S4.8f |
| figure | Figure S3 | Figure S4.8g |
| figure | Figure S4 | Figure S4.8h |
| figure | Figure S5 | Figure S4.8i |
| figure | Figure S6 | Figure S5.6a |
| figure | Figure S7 | Figure S5.6b |
| figure | Figure S8 | Figure S5.6c |
| new | U29_results.md §1–3 | S7 |
| new | U29_results.md §4; U29b_checks.md | S8 |
| new | U29_results.md §5; U29c_lboot_diag.md | S9 |
| new | Appendix D (U27 r2) | S10 |

### A2. Protocol deviations and post hoc decisions

#### S1.1 Summary up to draft v3a

*Historical record, written on 21 October 2026 (draft v3a); retained verbatim.*

The complete, dated deviation log is provided as `deviations.md` in the code repository. For each entry it records the date, the change, the reason, and whether the decision was made before or after any exposure-outcome association was seen. Key entries:

| Decision | Timing |
| --- | --- |
| Primary outcome changed from postoperative acute kidney injury to prolonged stay (prolonged postoperative stay or in-hospital death), | Before any exposure-outcome association was seen (overall |

| Decision | Timing |
| --- | --- |
| because only about 17% of surgeries had a preoperative creatinine; acute kidney injury retained as an exploratory outcome | acute kidney injury, length-of-stay, and disposition rates in a 127-patient subset had been seen) |
| Covariate coverage rule (<90% coverage excluded from the primary model); diagnosis-based chronic kidney disease and anaemia instead of eGFR and haemoglobin; year linear (later removed; see below), ASA in three categories, log case duration; heart failure removed | Before |
| Specification-curve details (strict artefact range 40-160 mmHg; baseline MAP definition; IPW dichotomisation at the 67th percentile; parametric bootstrap null with 500 replicates) | Before |
| Fluid volume not adjusted for in sensitivity analysis 7 (fluid records were infusion rates without volumes) | Before (seen while debugging on permuted outcomes) |
| Protocol and code committed to the local git repository (commit 1d6ebee, 2026-10-09 17:59:33 UTC+8; internal version control, not public preregistration); initial run of the main analysis on real outcomes 15 seconds later | — |
| Interpretation rule for the dose-response curve; gbm-IPW reported as "balance diagnostics failed" | After |
| Table S4.2a (linear and spline estimates side by side); using the linear per-10-minute OR (computed by code committed before results; model not specified in the protocol text) as the main effect summary; grouped presentation of the specification curve (216 continuous, 360 binary); removal of the uninformative emergent-exclusion row from Figure S4.8b | After |
| Year of surgery removed from all models (primary, sensitivity, propensity-score, imputation, specification-curve, and post hoc models), because MOVER dates are shifted by a random number of days per patient, so the year has no calendar meaning; identified during pre-submission review; results before and after the change are reported in the revision log | After (correction of an error) |
| Pre-submission review (2026-10-10; all decided after the results were seen, definitions recorded in the deviation log and committed before each analysis was run): year of surgery removed (see above); specification-curve null distribution increased from 500 to 2,000 replicates with Monte Carlo standard errors (including the pre-specified all-576 summary with continuous exposures per SD, so that its three P values come from the same replicates), summaries excluding balance-failed weighted specifications, and a spline extension; outcome definition (excluding hepatobiliary surgeries, 90th-percentile threshold, linear regression of log length of stay); Cox model with an exposure × log-time term and a piecewise model; exclusion of postoperative stays under 1 day; laboratory-defined anaemia and chronic kidney disease; exposure-construction variants (monitor chosen at each time point, coverage ≥95%, carry-forward 10 or 5 minutes or none, anaesthesia window) and arterial-cuff agreement; case duration as a spline, procedure × duration interaction, and procedure strata; blood-loss adjustment in surgeries with a record; exclusion of surgeries more than 24 hours after admission; internal validation (rms::validate) | After |
| All post hoc analyses (entropy balancing, negative-control exposure, additional E-values, g-computation, time-to-event analyses, calibration, influence, winsorising, neuraxial anaesthesia, baseline MAP, blood-pressure source, case-duration tertiles, blood loss and | After |

| Decision | Timing |
| --- | --- |
| transfusion, selection comparison, specification-curve rescaling, exploratory relative-threshold baseline) | |
| Supplementary analysis plan version 1.1 (Modules A–D) registered on the Open Science Framework (https://osf.io/4dp58; 2026-10-11, about 15:10 Taipei time); real-outcome runs began only after registration | After the primary results; before any real-outcome result of the supplementary analyses |
| Version 1.1 code freeze r2 (tag u-prereal-freeze-r2, commit 5fcf9e0): automatic retries for a transient software error, local saving of internal results, and reporting of the spline non-linearity P (Module B) and event counts (Module C); no change to estimands, models, covariates, populations, seeds, resample counts or failure rules | 2026-10-11, after registration of version 1.1 and before any real-outcome result |
| MOVER 384-specification subset (Module B): the frozen check of its null distribution against the archived replicates had a scoping error and compared no replicates; a separate check in a new process, without changing the frozen code or rerunning the analysis, found all 2,000 replicates identical | 2026-10-11, after the version 1.1 results (correction of the report) |
| Exposure-only measurement analyses in the full arterial-line populations of both databases (Supplement S5.1 and S5.3); no outcome examined (length of stay used only to define a descriptive subset) | Post hoc, after the version 1.1 results (2026-10-11 to 2026-10-12) |
| Version 2.0 code freeze changed from r1 (tag u2-prereal-freeze-r1, commit 945e7e7) to r2 (tag u2-prereal-freeze-r2, commit 18e2013): write verification, process time limit, per-scenario reproducibility check, a fix to the reproducibility tool, and final protocol wording; no change to any analysis code | 2026-10-14, before registration of version 2.0 |
| Simulation run-time projection corrected from 54.6 to 26.9 hours (the frozen projection counted failed attempts and one 5-hour hang as replicate run time); all 64 scenarios kept at 1,000 replicates, so the registered 500-replicate fallback was not used | 2026-10-14, after the timing pilot and before the formal simulation runs (author decision) |
| Supplementary analysis plan version 2.0 (Modules E, F, H, I and two sensitivity models) registered on the Open Science Framework (https://osf.io/dujma; 2026-10-14 16:58) | After all version 1.1 results; before any real-outcome analysis of version 2.0 |
| Process runner corrected so that the real-outcome authorisation is passed only to the Module E script: the frozen runner cleared it in every child process, so the guard blocked the first Module E run before any real outcome was read (tag u2-postreg-fix-r1, commit 49afa90); a permuted-outcome run with the corrected runner reproduced the earlier permuted-outcome results bit for bit; no change to any estimand, model, population, seed or decision rule | 2026-10-14, after the Module H, Module I and sensitivity-model results and before any Module E result |
| A file telling the package manager (renv) to skip the result and data folders (.renvignore) added during the simulation to stop start-up errors; no change to packages, code or computation; per-scenario reproducibility checks continued to pass | 2026-10-15 11:20, during the simulation runs, before any simulation result was aggregated |
| Module F aggregation run in chunks (one R process per scenario) in two independent passes and accepted only when all 65 aggregated objects were identical, because single-process aggregation hit an internal R error; only the frozen aggregation functions were used | 2026-10-16, after the simulation runs |
| False reassurance on the attenuation scale reported excluding the 3 M0 rows (0.057), because κ is undefined under M0 (protocol v2.0 §3.3); the frozen-code value including them (0.165) is kept in the reports and in Supplementary Table S5.5g | 2026-10-16, after the Module F results (author decision) |
| Manuscript tables report exact counts; MOVER event counts for oesophageal and hepatobiliary resections in Supplementary Table S5.5o (suppressed in internal reports) recounted with the same cohort and outcome definitions as Module I, without fitting any model | 2026-10-16, after all results (author decision) |

| Decision | Timing |
| --- | --- |
| Supplementary analyses incorporated into the manuscript (title, Abstract, Methods, Results, Discussion and Conclusions revised; Tables S4.2b and S4.2c, Figure S4.8d, Supplement S3 and S5.1–S5.5); all new text written after all results were known | 2026-10-16, after all results |

#### S1.2 Complete deviation log

*Historical record, written on 9–24 October 2026 (one dated entry per change); retained verbatim.*

*Entries added after draft v4 (3) are appended at the end of the last table; the log then has 235 dated entries.*

*Entries added after draft v5 (5) are appended after them; the log then has 240 dated entries.*

*Entries added after draft v6 (2) are appended after them; the log then has 242 dated entries.*

All entries of the project's deviation log (`deviations.md`, translated into English; see S3.6), including D-U29-1 to D-U29-3 and the U29c diagnosis. References to supplementary sections, tables and figures inside the log use the numbering current when each entry was written (see the numbering map at the end).

| Date | Change | Reason | Before results were seen? |
| --- | --- | --- | --- |
| 2026-10-09 | [Implementation detail] Postoperative time zero = time out of the operating room (OUT_OR_DTTM): "48 hours" and "7 days" are both counted from leaving the operating room; baseline creatinine is the most recent value within 30 days before entering the operating room (IN_OR_DTTM); creatinine drawn during surgery counts as neither baseline nor postoperative | The protocol did not state time zero; KDIGO studies of postoperative AKI usually start at the end of surgery | Yes (before the first run of 04) |
| 2026-10-09 | [Implementation detail] Laboratory results matched by patient identifier (MRN), not by surgery identifier (LOG_ID) | Preoperative tests may be recorded under other encounters such as outpatient visits; matching by LOG_ID would miss baseline creatinine | Yes |
| 2026-10-09 | [Addition] Exclusion for dialysis/end-stage kidney disease and the 4 comorbidities: besides the ICD-9 codes written in the protocol, the corresponding ICD-10 codes and diagnosis names | 5%–9% of the diagnosis table are ICD-10 codes; 41% of rows in patient_history lack a code | Yes |

| Date | Change | Reason | Before results were seen? |
|---|---|---|---|
| | are also matched (lists of codes and names in section 2 of 04_outcomes_covariates.R) | and have only a diagnosis name | |
| 2026-10-09 | [Implementation detail] Comorbidity codes: hypertension ICD-9 401–405 / ICD-10 I10–I13, I15; diabetes 250 / E08–E11, E13; chronic kidney disease 585, 403.x1, 404.x2–x3 / N18, I12, I13; heart failure 428, 402.x1, 404.x1, 404.x3 / I50, I11.0, I13.0, I13.2 (following the Quan 2005 Elixhauser coding); sources are the diagnoses of the current encounter + past history (past history has no dates) | The protocol named the diseases but listed no codes | Yes |
| 2026-10-09 | [Implementation detail] Surgical approach: name contains LAPAROTOMY → open; otherwise contains LAPAROSCOP or ROBOT → minimally invasive (laparoscopic/robotic); contains neither (e.g. WHIPPLE PROCEDURE, GASTRECTOMY, TOTAL) → open | For example, "LAPAROSCOPY, DIAGNOSTIC, WITH EXPLORATORY LAPAROTOMY AND LIVER RESECTION" is in fact open surgery | Yes |
| 2026-10-09 | [Implementation detail] Order of exclusions follows section 3 of the protocol: first apply the criteria of age, exposure quality, dialysis/ESRD and availability of creatinine, then keep the "first eligible" surgery of each patient | The order of steps differs slightly between the protocol and the project rules; the protocol prevails | Yes |
| 2026-10-09 | [Implementation detail] Non-home discharge: a discharge disposition beginning with "Home" counts as home; all others (nursing facility, rehabilitation, hospice, etc.) count as non-home; for in-hospital deaths this outcome is missing | The protocol did not state how deaths are handled; patients who died have no discharge disposition | Yes |
| 2026-10-09 | [Implementation detail] AKI stage 3 = peak within 7 days ≥3.0 times baseline, or peak ≥4.0 mg/dL (with the AKI criterion already met); the data have no reliable dialysis records, so the criterion "initiation of renal replacement therapy" is not used | Operationalisation of the original KDIGO criteria | Yes |
| 2026-10-09 | [Protocol change 1] New script 04a_data_audit.R: for the analysis cohort (adequate blood pressure, first surgery per patient), audit the coverage of each outcome and covariate, stratified by year of surgery; for the laboratory and medication tables, report preoperative/intraoperative/postoperative coverage and the range of years | 04 found that MOVER laboratory data essentially cover only the inpatient stay; data completeness had to be understood systematically first | Yes (no exposure–outcome association seen; the overall incidence of AKI, length of stay and discharge disposition in a subset of 127 patients had already been seen) |
| 2026-10-09 | [Protocol change 2] Primary outcome changed from "AKI within 7 postoperative days" to "prolonged postoperative stay or in-hospital | Only about 17% of surgeries had a preoperative baseline creatinine (127 | Yes (as above) |

| Date | Change | Reason | Before results were seen? |
|---|---|---|---|
| | death": postoperative stay = discharge time − time out of the operating room (days); prolonged = above the P75 of the procedure type (computed separately for colorectal, pancreatic, gastric and oesophageal; types with <30 cases combined as "other"); in-hospital death counts as the outcome. Secondary outcome: non-home discharge (home care counts as home; deaths excluded from the denominator). AKI becomes an exploratory analysis, only in the subset with a baseline creatinine within 30 days before surgery, with the definition unchanged; selection bias is stated in the paper | surgeries, 18 AKI), so the original protocol could not be modelled reliably, and the subset is subject to selection bias | |
| 2026-10-09 | [Implementation detail of protocol change 2] The main analysis cohort no longer requires creatinine; dialysis/end-stage kidney disease is excluded by diagnosis (exclusion criterion 1 of the protocol kept); the exclusion "baseline creatinine ≥4.0" applies only to the AKI subset (most of the main cohort have no baseline creatinine, so it cannot be applied consistently to everyone); P75 is computed from all patients of that procedure type with a postoperative stay (including deaths); postoperative stay <0 is treated as a data error and set to missing | Exclusion criteria designed for the AKI outcome in the original protocol had to match the new outcome | Yes |
| 2026-10-09 | [Protocol change 3] Covariate rule: variables with coverage <90% do not enter the main model; if baseline eGFR and preoperative haemoglobin fall short, chronic kidney disease and anaemia defined by diagnosis codes are used instead (anaemia: ICD-9 280–285 / ICD-10 D50–D64, or diagnosis name containing anemia). The final covariate list is fixed after the 04a audit and before any association is examined | Preoperative laboratory values are missing on a large scale; imputing variables with such high missing proportions is unreliable | Yes |
| 2026-10-09 | [Protocol change 4] New study aim, "specification curve (multiverse) analysis": the main analysis remains the pre-specified cumulative minutes with MAP<65; in addition the threshold (MAP 55/60/65/70; a fall of 20%/30% from the preoperative PRE-OP baseline, conditional on an audit of preoperative MAP coverage), the exposure metric (cumulative minutes, AUC, TWA, any episode ≥5 minutes), the blood-pressure source (all/invasive only/non-invasive only), the artefact range (strict/lenient), the carry-forward limit for readings (5/15 minutes) and the model (logistic regression/IPW) are varied systematically; the specification curve is reported with joint inference (the framework of Simonsohn, Simmons and Nelson 2020, Nature Human Behaviour: median effect, number of significant specifications in the same direction, combined Z; the null distribution generated by | Lets readers see how much the conclusions depend on analytic choices; increases transparency | Yes |

| Date | Change | Reason | Before results were seen? |
|---|---|---|---|
| | resampling under an "imposed null effect"). Details still open, to be fixed before running: the limits of the strict artefact range, the algorithm for preoperative baseline MAP, the dichotomisation cut-off for IPW specifications, and the method of constructing null data for a binary outcome | | |
| 2026-10-09 | [Protocol change 5] The above changes were made in sections 5, 6, 7 and 8 of the study protocol document, and a section on the specification curve was added | The protocol document must match the actual analysis | Yes |
| 2026-10-09 | [Covariates finalised] Main-model covariates: age, sex, ASA class, procedure type, laparoscopic/robotic vs open, case duration, year of surgery, hypertension, diabetes, heart failure, chronic kidney disease (diagnosis), anaemia (diagnosis). Not included: BMI (coverage 76.6%), baseline eGFR and preoperative haemoglobin (both 17.0%). New sensitivity analysis: BMI multiply imputed with mice (m = 20) and put back into the main model | Based on the 04a audit and the coverage rule of ≥90% | Yes (no exposure–outcome association seen) |
| 2026-10-09 | [Specification-curve details finalised] Artefact range: lenient = MAP 20–200 (main analysis), strict = MAP 40–160. Preoperative baseline MAP = median of all PRE-OP MAP readings within 24 hours before entering the room; ≥1 reading suffices; patients without a baseline are excluded only from the relative-threshold specifications. IPW specifications: each exposure metric is dichotomised at the cohort's 67th percentile, values ≥ that cut-off being exposed; if the 67th percentile is 0, >0 counts as exposed; the propensity score always uses logistic regression (gbm only for the IPW robustness check already in section 7 of the protocol). Null distribution: parametric bootstrap—predicted probabilities for each patient from a logistic model with covariates only and no exposure, outcomes simulated from these probabilities, all specifications rerun, repeated 500 times | The 4 details left "open" in the previous entry had to be fixed before running | Yes (no exposure–outcome association seen) |
| 2026-10-09 | [Protocol document] Title, section 1 and the table of "decisions made" in section 10 changed to the new primary outcome, and outdated wording about AKI as the primary outcome deleted; the details above written into section 9, and the BMI imputation sensitivity analysis into section 7 | The protocol document must match the actual analysis | Yes |
| 2026-10-09 | [Model degrees of freedom reduced] In the main model, year of surgery becomes a continuous linear term; ASA is merged into three classes (1–2 / 3 / 4–5); case duration is log-transformed and entered as continuous; the coding of the other covariates is unchanged | 183 primary outcome events; the original coding used about 19–23 degrees of freedom, about 8–10 events per degree of freedom, at the empirical lower limit | Yes (no exposure–outcome association seen) |
| 2026-10-09 | [Heart failure] Heart failure removed from the model and reported only in Table 1 | Heart failure <11 cases; entering it in the model | Yes |

| Date | Change | Reason | Before results were seen? |
| --- | --- | --- | --- |
| | | would make the estimates unstable | |
| 2026-10-09 | [Secondary outcome model] Non-home discharge (64 events) uses the pre-specified reduced model: linear exposure term + age + ASA in three classes + procedure type dichotomised (colorectal vs other) + surgical approach | Few events; the full model would overfit | Yes |
| 2026-10-09 | [AKI subset] The 17 AKI cases get descriptive statistics and an unadjusted OR only, no multivariable model | Too few events | Yes |
| 2026-10-09 | [Flow diagram] The STROBE flow diagram of the paper uses exact numbers (none of the 8 clauses of the MOVER data use agreement contains a small-cell rule); output_safe reports keep <11 suppression and secondary suppression | Journals require exact numbers in flow diagrams | Yes |
| 2026-10-09 | [Debugging procedure] 05 is first run to completion on data in which "all outcome variables are jointly permuted across patients" (set.seed fixed), and stopped once the code is confirmed correct; running on real data requires separate confirmation after the protocol is finalised. All outcomes are permuted (the primary outcome and its components, non-home discharge, AKI-related variables); otherwise the secondary-outcome and AKI analyses would use real outcomes during debugging | Prevents real associations from leaking during debugging | Yes |
| 2026-10-09 | [Implementation detail · to be confirmed] Specification curve: (i) "invasive only/non-invasive only" = only surgeries for which 03 selected that blood-pressure source (consistent with robustness check 6 in section 7), without recomputing each surgery from one source only; (ii) the analysis cohort is fixed as the main analysis cohort in all specifications (no re-screening of the quality criteria when the carry-forward limit or the artefact range changes), except the relative-threshold specifications (patients without a preoperative baseline excluded); (iii) to make effects comparable across exposure metrics, continuous metrics enter logistic specifications as linear terms with the OR reported per 1 standard deviation, and the binary metric (any episode ≥5 minutes) is reported as an OR; IPW specifications report the OR of the binary exposure; (iv) the preoperative baseline for relative thresholds is computed from readings filtered by that specification's artefact range | Implementation details not covered by the protocol | Yes |
| 2026-10-09 | [Implementation detail · to be confirmed] Robustness check 7, "additional adjustment for vasopressors and fluids": vasopressor = any administration record of phenylephrine, norepinephrine, ephedrine, vasopressin or epinephrine during surgery (room entry to exit); | Implementation details not covered by the protocol | Yes |

| Date | Change | Reason | Before results were seen? |
| --- | --- | --- | --- |
| | fluids = total intraoperative crystalloid (drug names beginning with PLASMA-LYTE A IV, LACTATED RINGERS IV, SODIUM CHLORIDE 0.9 % IV SOLN/BOLUS; excluding flushes FLUSH, irrigation IR, saline containing drugs and glucose-containing fluids; unit mL; administration actions Given / New Bag / Bolus / Fluid - Given by Anesthesia / Given by Other), taken as log(1+mL); vasopressors exclude local anaesthetics such as LIDOCAINE-EPINEPHRINE, and only actual administration actions count (excluding Missed, Held, Canceled, Due, Stopped, etc.). The quality of infusion dose records in the medication table has not been validated, so this is an exploratory adjustment. For the alternative exposures (MAP<55, AUC65, TWA65, relative threshold), a linear term is used if the spline knots are not unique | | |
| 2026-10-09 | [Robustness check 7 adjusted] Additional adjustment for intraoperative vasopressors only, not for fluid volume | Checking the medication table during debugging (outcomes permuted): about 98% of intraoperative crystalloid records have the unit mL/hr and an essentially empty dose field (only about 3% numeric), and the action is mostly "Fluid - Given by Anesthesia", so total intraoperative fluid cannot be computed. Extracting intake from the flowsheets is possible future work | Yes (only the units and action categories of the medication records were examined; no exposure–outcome association seen) |
| 2026-10-09 | [05 debugging fixes] Secondary suppression in both the row and column directions added to Table 1 and to the table of crude incidence by exposure group; the empirical P value of the specification-curve null distribution changed to (k+1)/(N+1); when a spline cannot be fitted the reason is stated (knots not unique or no convergence) | Reporting and computational details found during debugging | Yes (outcomes in the debugging data were permuted) |
| 2026-10-09 | [Implementation detail] Creatinine/haemoglobin values: the symbols "<" and ">" are removed before taking the number; creatinine with a unit containing mol is divided by 88.4; haemoglobin in g/L is divided by 10; plausible range of haemoglobin 3–25 g/dL | Cleaning of laboratory value formats and units | Yes |

##### *Record of protocol freezes*

- Time of freeze: 2026-10-09 17:59:33 (UTC+8)

- Freeze commit: `1d6ebee5b63828aa79900b1c134687b18d3a9d3f` (commit message "Protocol frozen before main analysis")
- Frozen content: protocol_frozen_v1.md, all analysis code (01–05, 04a, config.R) and this file
- Before the freeze, 05 had been run only on data in which "all outcomes were jointly permuted across patients" (debugging), never on real data.
- Any later change to the protocol, definitions, thresholds, covariates or analysis code must be recorded in this file as a deviation (stating whether real results had been seen when the change was made).

*Post hoc additions after the freeze (all decided after the real results of script 05 were seen)*

| Date | Content | Reason | Before results were seen? |
| --- | --- | --- | --- |
| 2026-10-09 | [Post hoc addition, decided after the freeze] Interpretation rule: the dose–response is judged by the overall spline test ($P = 0.004$) and the non-linearity test ($P = 0.555$), with the conclusion "an association exists and is consistent with linearity"; pointwise confidence intervals (relative to 0 minutes) are not used to judge "from how many minutes an association exists" | Pointwise intervals relative to the reference point are wide by construction and unsuitable for judging a threshold | No (after the results were seen) |
| 2026-10-09 | [Post hoc addition, decided after the freeze] The gbm-IPW balance diagnostic failed (log case duration SMD 0.188), so its OR cannot be interpreted; the paper states "balance diagnostic failed", and the estimate is used neither as supporting nor as contrary evidence | The pre-specified balance criterion (SMD $<0.1$) was not met | No |
| 2026-10-09 | [Post hoc addition, decided after the freeze] Entropy balancing (WeightIt, method = "ebal", ATE), comparing the same MAP$<65$ $\geq 15$ vs $<15$ minutes, with the balance table and OR reported; reported whatever the result, with lower standing than the pre-specified analyses | A weighting method added after gbm failed to achieve balance | No |
| 2026-10-09 | [Post hoc addition, decided after the freeze] Negative-control exposure: cumulative minutes with intraoperative MAP between 65 and 100 mmHg (artefact range 20–200, carry-forward of readings 15 minutes, the same | Checks residual confounding by factors such as case duration | No |

| Date | Content | Reason | Before results were seen? |
|---|---|---|---|
| | blood-pressure source rule as the main exposure), with exactly the same covariates as the main model; OR reported per IQR | | |
| 2026-10-09 | [Post hoc addition, decided after the freeze] Additional E-values: the IQR contrast (P25 vs P75) and the 60 vs 0 minutes contrast (from the main spline model), converted from OR to RR for a common outcome (rare = FALSE) | Makes the E-values correspond to clinically meaningful exposure contrasts | No |
| 2026-10-09 | [Post hoc addition, decided after the freeze] The relative threshold (a fall of ≥20% from the preoperative baseline) is now reported as an OR per IQR, with a description of its exposure distribution (median, IQR, proportion equal to 0) and of the distribution of preoperative baseline MAP | The per-10-minute scale may not suit the distribution of this exposure | No |
| 2026-10-09 | [Post hoc addition, decided after the freeze] Standardised absolute risk (g-computation): the main spline model (knots fixed at those of the main analysis) predicts the average risk of the whole cohort at exposures of 0, 15, 30 and 60 minutes; the "risk difference per 10 minutes" is defined as the average change in predicted risk when each patient's actual exposure is increased by 10 minutes (average marginal effect); 95% CI from 1000 non-parametric bootstrap resamples (percentile method) | Expressing the effect as absolute risk eases clinical interpretation | No |
| 2026-10-09 | [Code change after the freeze, analysis unchanged] 05_main_analysis.R now exports results: estimates (tables/05_estimates.csv), Table 1 (tables/05_table1.csv) and the dose–response curve (tables/05_dose_response.csv); 05b likewise exports 05b_estimates.csv and 05b_gcomp.csv; the new 06_figures.R reads only these exported files to draw the figures (y-axis ticks of the dose–response figure corrected). After rerunning 05, 05_results.txt was checked against the first run and found identical | Numbers in the paper's tables and figures are taken directly from the analysis output, avoiding manual transcription | No (after the results were seen; no model, definition or value changed) |
| 2026-10-09 | [Run record] The first real-data run of the specification curve was terminated by the system between simulations 475 and 500 (running at the same time as 05b; insufficient memory suspected); | Faithful record of the runs | — |

| Date | Content | Reason | Before results were seen? | | |
| --- | --- | --- | --- | --- | --- |
| | the second hit an R "locked binding" error at simulation 125 (the script file was modified during the run); the third was run alone. The random seed is fixed, so the results do not depend on the interruptions | | | | |
| 2026-10-09 | [Post hoc analysis, decided after the freeze] Reproducibility check: after rerunning 05, the main results were checked against the first run and found identical; R package versions locked with renv (renv.lock committed to git) | Reproducibility | No | | |
| 2026-10-09 | [Post hoc analysis, decided after the freeze] Neuraxial anaesthesia/epidural catheter: coverage audited first; definition = main anaesthesia type Epidural/Spinal/Regional, or an epidural-type catheter in patient_lda placed from 7 days before room entry until room exit (flo_meas_name containing EPIDURAL or Line_Group_Name containing Epidural); added to the main model (linear exposure term) as an extra covariate, with the relative change in the log OR reported | Neuraxial anaesthesia both causes hypotension and affects postoperative recovery, so it is a potential confounder | No | | |
| 2026-10-09 | [Post hoc analysis, decided after the freeze] Preoperative baseline MAP (median PRE-OP MAP within 24 hours before room entry) added to the main model as a continuous variable; in the subset with a baseline, compared with the model "without baseline MAP"; then added together with neuraxial anaesthesia | Baseline blood pressure determines an individual's exposure relative to an absolute threshold | No | | |
| 2026-10-09 | [Post hoc analysis, decided after the freeze] Time-to-event analysis: time = postoperative stay (from leaving the operating room, days), event = discharged alive, with in-hospital death as a competing event; cause-specific Cox (survival::coxph) and Fine-Gray (cmprsk::crr) models, covariates as in the main model, exposure per 10 minutes; HR <1 means slower discharge; proportional hazards tested with Schoenfeld residuals | Analyses length of stay directly, without depending on the P75 cut-off | No | | |
| 2026-10-09 | [Post hoc analysis, decided after the freeze] Model diagnostics: calibration of the main spline model (rms::calibrate, 200 bootstrap resamples) and the Hosmer-Lemeshow test (deciles of predicted risk, 8 | dfbetas | $> 2/\sqrt{n}$ for the exposure coefficient removed and the model refitted, and | Checks whether the conclusions depend on a few extreme cases | No |

| Date | Content | Reason | Before results were seen? |
|---|---|---|---|
| | degrees of freedom); influential observations: in the linear model, cases with | | separately the 1 most influential case removed; exposure truncated at the 99th percentile and the linear and spline models rerun |
| 2026-10-09 | [Run record] The third background run of the specification curve (PowerShell output redirection) produced no output for 70 minutes, for reasons not found, and was terminated; it was rerun in the foreground and finished in 7.1 minutes. When 05 was then rerun, the installed files of the WeightIt package were found to be corrupt (lazy-load database corrupt, probably related to the terminated process); after reinstalling the same version 2.0.0, the reports of 05 and 05b matched the first runs line by line (except version numbers and timestamps); the first run of 05c hit an R "locked binding" error and ran normally when rerun once | Faithful record of the runs; reproducibility check passed | — |
| 2026-10-09 | [Reproducibility] renv initialised and snapshotted; renv.lock records all R package versions (R 4.6.1; WeightIt 2.0.0; rms 8.1.1, etc.) and was committed to git | Reproducibility | No |
| 2026-10-09 | [Code change after the freeze, analysis unchanged] Fix to the result-export function of 05 (a naming problem that exported the IPW row estimate as NA; the values in the report were already correct); x-axis ticks of the forest plot in 06 set manually | Figure fix | No |

##### *Third set of post hoc analyses (decided 2026-10-09 19:47; all post hoc, after all real results of 05, 05b and 05c were seen)*

| Date | Content | Reason | Before results were seen? |
|---|---|---|---|
| 2026-10-09 | [Post hoc analysis, decided after the freeze] Unified effect scale: pre-specified primary inference = overall spline test ($P = 0.004$); effect summary = OR per 10 minutes from the linear model (based on the non-linearity test, $P = 0.555$). The E-values, g-computation | In 05b the g-computation and the IQR/60 vs 0 contrasts used the spline model, whereas the E-values (per 10 minutes) used the linear | No |

| Date | Content | Reason | Before results were seen? |
| --- | --- | --- | --- |
| | (standardised risks at 0/15/30/60 minutes, risk difference per 10 minutes), the IQR contrast (P25 vs P75) and the 60 vs 0 contrast are each computed for both the linear and the spline model and labelled; the main text uses the linear model and the supplement the spline | model, so the scales were inconsistent | |
| 2026-10-09 | [Post hoc analysis, decided after the freeze] Scale of the specification curve: logistic specifications with a continuous exposure now report the OR per IQR (per standard deviation, noted, when the IQR is 0), and the binary-exposure specifications (≥5 minutes, IPW) are listed separately; the median OR, the proportion significant and the three null-distribution P values (500 parametric bootstrap resamples) are recomputed, with the differences before and after reported | In the original specification curve, continuous exposures were scaled per standard deviation and binary exposures as exposed vs unexposed, and the median was taken over both together | No |
| 2026-10-09 | [Post hoc analysis, decided after the freeze] Stratification by tertiles of case duration: OR per 10 minutes (linear) estimated within each tertile, with a likelihood-ratio test of the exposure × duration-tertile interaction | Checks residual confounding by case duration | No |
| 2026-10-09 | [Post hoc analysis, decided after the freeze] Intraoperative blood loss: coverage audited first (QBL and Blood Administration transfusion records in the flowsheets); if coverage is ≥80%, log(1+blood loss in mL) and transfusion (yes/no) are added to the main model as a sensitivity analysis, noting that they may be mediators rather than confounders | Blood loss can both cause hypotension and affect postoperative recovery | No |
| 2026-10-09 | [Post hoc analysis, decided after the freeze] Blood-pressure source (invasive / non-invasive) added to the main model as a covariate | Invasive and non-invasive measurement detect hypotension at different rates | No |
| 2026-10-09 | [Post hoc analysis, decided after the freeze] Selection bias: baseline characteristics (age, sex, ASA, procedure type, approach, duration) of the 730 analysed patients compared with those excluded for inadequate intraoperative blood-pressure data, with SMDs reported | Assesses whether the exclusions caused selection bias | No |
| 2026-10-09 | [Post hoc analysis, decided after the freeze; exploratory analysis proposed after the negative relative-threshold result, for hypothesis generation only] Baseline redefined as the median of PRE-OP MAP readings ≥2 hours before room entry (between 24 and 2 hours before room entry), with coverage reported first; if ≥50%, the "fall ≥20%" analysis is redone | Readings in the last 2 hours before room entry may be affected by anxiety and premedication | No |
| 2026-10-09 | [Presentation in the paper] The negative control goes to the supplement with its structural flaw stated; the HR is described as a time-averaged effect; the forest plot is split into "pre-specified analyses" and "post hoc analyses", with hollow markers for analyses that failed the balance check; the paper's Table 1, flow diagram | Decided in discussion with the collaborator | — |

| Date | Content | Reason | Before results were seen? |
|---|---|---|---|
| | and supplementary tables use exact numbers and are stored in manuscript/ (not in output_safe) | | |
| 2026-10-09 | [Run results] Coverage of blood loss 79.3% (below the pre-specified 80% threshold) and intraoperative transfusion records in <11 surgeries → by rule not added to the model; coverage of a baseline ≥2 hours before room entry 23.8% (below 50%) → by rule the exploratory analysis is not done; the cohort has no emergency surgery, so pre-specified robustness check 5 (excluding emergencies) equals the main analysis and is uninformative; because of the many 0 values, the rms spline knots actually lie at the 23rd, 63rd and 92nd percentiles of the exposure distribution (1, 15 and 74 minutes), and the paper's methods describe them as such | Faithful record; thresholds applied as pre-set, not relaxed because a value was close to them | — |
| 2026-10-09 | [Paper] Draft of manuscript/ (English manuscript, supplement, STROBE/RECORD checklists, references); the main text summarises the effect with the linear model, and the spline-derived quantities go to Supplement S4; references are limited to entries verified in the literature review, and unverified information is marked [VERIFY] | At the collaborator's request | — |

##### *Review round 1: changes to the presentation of analyses (after all results were seen; no estimate changed)*

| Date | Content | Reason | Before results were seen? |
|---|---|---|---|
| 2026-10-09 | [Presentation] New Table 2 in the main text, listing side by side the OR per 10 minutes, per IQR (27 vs 2) and for 60 vs 0 minutes from the linear and the spline model, the standardised risks and risk differences from g-computation, and the E-values; the methods state that the protocol pre-specified the spline model as the primary analysis and pre-specified reporting an OR per 10 minutes without stating which model the latter would use, and that the linear term was chosen after the non-linearity test $P = 0.555$ had been observed | Reviewer comment: avoid presenting in the main text only the model more favourable to the conclusion | No (post hoc) |
| 2026-10-09 | [Presentation] The specification curve is reported grouped into continuous (216) and binary (360) exposures, keeping the overall result over all 576, and the grouped presentation is noted as a post hoc decision | The two kinds of specification have different effect scales | No |
| 2026-10-09 | [Presentation] The row "excluding emergencies" removed from the forest plot (no emergency surgery in the cohort, so identical to the main analysis), noted only in the supplement | The row is uninformative | No |
| 2026-10-09 | [Presentation] Conclusion reworded: an association exists (pre-specified overall test $P = 0.004$), the OR per 10 | Reviewer comment | No |

| Date | Content | Reason | Before results were seen? |
| --- | --- | --- | --- |
| | minutes from the linear model is 1.10, the precision of the effect size depends on the model specification, no association is seen with the relative threshold or the binary exposures, and no causal conclusion can be drawn; the main text uses no counting statements such as "Y of X items support" | | |

##### *Pre-submission review (from 2026-10-10; all after all original results were seen; results before and after each change are reported; original version at git tag v1-pre-review)*

| Date | Content | Reason | Before results were seen? |
| --- | --- | --- | --- |
| 2026-10-10 | [Deletion · error correction] Year of surgery removed as a covariate from all models: the main model (spline and linear), all robustness/sensitivity analyses, the propensity models of gbm-IPW and entropy balancing, the BMI multiple-imputation model, the specification curve (including the model generating the null distribution) and all post hoc analyses in 05b/05c/05d; the row "year of surgery" deleted from Table 1. Section 6 of the original protocol (protocol_frozen_v1.md, line 112) lists year (continuous linear term), so this entry is a deviation from the protocol. After the deletion the main model has 17 → 16 degrees of freedom | Year comes from timestamps shifted at random per patient (MOVER description paper Samad 2023, JAMIA Open, ooad084: "dates were shifted by a random number of days… linked to each patient"), so it has no calendar meaning; the data contain no unshifted year field (R2 audit); found during the pre-submission review | No (after the original results were seen; for error correction, not to change the results; results before and after the change are reported) |
| 2026-10-10 | [Implementation] New switch MAKE_FIGURES in config.R (default FALSE): 05, 05c and 07 draw figures only when MAKE_FIGURES=1; | The user asked for figures only after all values had | — |

| Date | Content | Reason | Before results were seen? |
|---|---|---|---|
| | no figures in review stages 0–14 | been verified | |
| 2026-10-10 | [Run record] When stage 2 was rerun, the "install.packages if a package is missing" logic at the top of 05 was triggered by mistake by a transient locked-binding error while R loaded packages: the first run idled in the download step for 33 minutes and was terminated; the second began installing WeightIt 2.1.0 from CRAN (the lock file has 2.0.0), was noticed and terminated, and 2.0.0 was restored with renv::restore; the lazy-load database of WeightIt was then corrupt (as in the entry of 2026-10-09) and was reinstalled from source with renv::install('WeightIt@2.0.0', rebuild = TRUE), and all 13 analysis packages were force-loaded object by object to confirm that none was corrupt. Automatic installation in all scripts was replaced by need_pkgs() in config.R: a missing package stops the run with an error and is not installed. The first two failed runs produced no result files; the third was interrupted at IPW, and its partial output was overwritten by the complete rerun that followed | Faithful record of the runs; ensures that package versions match renv.lock | — |
| 2026-10-10 | [Post hoc, added during the pre-submission review, specified after the results were known; written down before running] Stage 4 sensitivity analysis replacing diagnosis-based definitions with preoperative laboratory values: anaemia = most recent haemoglobin within 30 days before room entry <13 g/dL (men) or <12 g/dL (women) (WHO criteria); chronic | Diagnosis tables (especially the undated past-history table) may include diseases already cured or arising only after surgery; the direction of | No (after the original results were seen) |

| Date | Content | Reason | Before results were seen? |
|---|---|---|---|
| | kidney disease = baseline eGFR <60 mL/min/1.73m² (CKD-EPI 2021, baseline creatinine defined as in the main analysis). Only in the subset with both laboratory values (about 17% of surgeries); model = linear exposure per 10 minutes + the other main-model covariates, with the laboratory definitions replacing the diagnosis definitions; the results with the diagnosis definitions in the same subset and a concordance table of the two definitions are reported as well. Reported whatever the result, with lower standing than the pre-specified analyses | misclassification needed checking | |
| 2026-10-10 | [Post hoc, added during the pre-submission review, specified after the results were known; written down before running] Stage 5 sensitivity analyses of exposure construction (exposure computed with bp_metrics() of R_exposure_engine.R, verified to agree with 03 surgery by surgery): (1) mixed time-point rule: at each time point the invasive reading is used if there is one, otherwise the cuff (keeping cuff readings before catheter insertion and after removal); (2) only surgeries with coverage ≥95% (original exposure); (3) carry-forward limit for readings of 10 minutes; (4) 5 minutes; (5) no filling: each reading represents at most 1 minute (the time resolution of the flowsheets), a lower bound of exposure that clearly underestimates the exposure of cuff-monitored surgeries (median interval 3 minutes); (6) time window from | Checks how far the conclusions depend on details of exposure construction (source rule, coverage, gap filling, time window) | No (after the original results were seen; the description of the exposure distribution had been seen in the first part of R5, no association) |

| Date | Content | Reason | Before results were seen? |
| --- | --- | --- | --- |
| | anaesthesia start to end (originally into/out of the operating room). Each variant uses the main-model covariates and reports the linear OR per 10 minutes and the overall test P of the spline rcs(exposure, 3); when the proportion of exposure equal to 0 is too high or the knots are not unique, only the linear result is reported. Reported whatever the result, with lower standing than the pre-specified analyses | | |
| 2026-10-10 | [Post hoc, added during the pre-submission review, specified after the results were known; written down before running] Stage 6, functional form of case duration and procedure type: (1) log(case duration) in the main model replaced by rcs(log(case duration), 4); (2) a procedure type × log(case duration) interaction added to the main model (likelihood-ratio test; interaction P reported); (3) stratified by procedure type (colorectal, pancreatic, other = gastric + oesophageal + hepatobiliary), with the linear OR per 10 minutes estimated in each stratum with the other main-model covariates (the within-stratum constant term dropped automatically). All report the linear OR per 10 minutes; (1)(2) also report the overall test P of the spline exposure. Reported whatever the result, with lower standing than the pre-specified analyses | Case duration, as a proxy for complexity, may affect residual confounding through its functional form and its relation to procedure type | No (after the original results were seen) |
| 2026-10-10 | [Error correction · variable identification] The emergency variable (procedure name containing EMERGENT) is 0 for everyone in the analysis cohort. Audit: 529 procedure | The identification rule cannot capture emergency surgery | No (pre-submission review) |

| Date | Content | Reason | Before results were seen? |
| --- | --- | --- | --- |
| | names in the whole database contain EMERGEN, but MOVER's ASA field is a text description without an "E" emergency suffix, there is no other emergency field, and the names of procedures shared by elective and emergency surgery, such as colorectal resections, never carry EMERGENT. Judged a structural failure of identification (it cannot be concluded that the cohort has no emergencies). Handling: the variable was not in the main model and enters no model; the row "emergency" deleted from Table 1 and explained in a note; pre-specified sensitivity analysis 5 reported as "emergencies cannot be identified; the analysis is uninformative" | | |
| 2026-10-10 | [Post hoc, added during the pre-submission review, specified after the results were known; written down before running] Stage 7: (1) intraoperative blood loss: in surgeries with QBL records (from room entry to 1 hour after room exit, 0–20,000 mL), log(1 + blood loss in mL) added to the main model, with blood loss taken as the maximum recorded for each surgery (same definition as 05d); variant: the sum of the records for surgeries with several records; the result in the same subset without blood loss reported as well. Blood loss may be both a confounder and a mediator, and the results are interpreted accordingly. (2) As a substitute for emergency status, surgeries that entered the operating room >24 hours after admission (possibly emergencies or operations | Coverage of blood loss, 79.3%, did not reach the pre-specified 80% threshold (the pre-specified analysis is not done; this is a separately labelled post hoc analysis); emergencies cannot be identified directly | No (after the original results were seen) |

| Date | Content | Reason | Before results were seen? |
| --- | --- | --- | --- |
| | decided during the stay) are excluded and the main model refitted. Both report the linear OR per 10 minutes and the overall spline P; reported whatever the result | | |
| 2026-10-10 | [Post hoc, added during the pre-submission review, specified after the results were known; written down before running] Stage 8 outcomes: (1) main model refitted after excluding the hepatobiliary group (n = 14) (linear OR per 10 minutes and overall spline P); (2) prolonged-stay threshold changed to the 90th percentile of each procedure type (grouping rule as for P75: types with <30 cases combined as "other"; in-hospital death counts as the outcome); (3) continuous outcome: linear regression of log(postoperative days), covariates as in the main model, reporting the geometric mean ratio per 10 minutes, $\exp(\beta)$, with 95% CI; in-hospital deaths (fewer than 11) excluded as pre-specified, without substitution; (4) proportional hazards of the cause-specific Cox model: cox.zph P reported separately for the exposure term and globally; if the exposure violates proportional hazards, an exposure × log(time) interaction is added with tt(), with HRs reported at days 2, 5 and 10, and a piecewise model (0–5, 5–10, >10 days; survSplit) reports the HR in each period. Reported whatever the result | The primary outcome is defined by the cohort distribution, so the threshold and the form of the outcome need sensitivity analyses; for the Cox model only "time-averaged effect" had been written | No (after the original results were seen) |
| 2026-10-10 | [Post hoc, added during the pre-submission review, specified after the results were known; written down before running] Stage 8 data quality: | The outcome may be measured with error | No (after the original results |

| Date | Content | Reason | Before results were seen? | | | | |
|---|---|---|---|---|---|---|---|
| | 21 surgeries in the analysis cohort have a postoperative stay <1 day (median 3.5 hours; admission to discharge median 9.9 hours; all inpatient surgeries, discharge disposition Home Routine), which is implausible for major gastrointestinal resections and suggests errors in the recorded discharge time. Sensitivity analysis: surgeries with a postoperative stay <1 day excluded, the P75 outcome threshold not recomputed (original threshold kept), and the main model refitted (linear OR per 10 minutes, overall spline P). The main analysis is unchanged | | were seen) | | | | |
| 2026-10-10 | [Implementation] renv activation check added to config.R: the run stops if the first entry of .libPaths() is not the renv project library (prevents falling back to the user library after a transient failure of renv loading at R start-up) | Protection of the run environment | — | | | | |
| 2026-10-10 | [Post hoc, added during the pre-submission review, specified after the results were known; written down before running] Stage 9 audit of the specification curve (R9_spec_curve.R; the definitions, exposure engine and models of the 576 original specifications identical to 05d): (1) number of null-distribution simulations increased from 500 to 2,000 (seed 20261009), with the Monte Carlo standard error sqrt(p(1−p)/B) of each P value and the run time reported; (2) details of all specifications exported (dimensions, n, events, effect scale, convergence, estimate and CI; | SMD | after weighting, the maximum and 99th percentile of the weights, and the effective sample size); (3) weighted specifications with a maximum | SMD | ≥0.1 after weighting are labelled "balance failed", and a summary excluding them is reported as well (only the IPW specifications that failed balance are excluded | Transparency of the specification curve and precision of the null distribution | No (after the original results were seen) |

| Date | Content | Reason | Before results were seen? | |
|---|---|---|---|---|
| | for weighted specifications also the maximum | | | , and they are excluded from the null distribution too); (4) extension dimension "linear vs spline": for each of the 216 continuous-exposure logistic specifications, rcs(exposure, 3) (Hmisc default knots) is fitted and the OR of the P75 vs P25 contrast and the overall spline Wald P are reported; extension specifications are reported separately from the original 576 and do not enter the |

| Date | Content | Reason | Before results were seen? | | |
|---|---|---|---|---|---|
| | | | | | original null-distribution test |
| 2026-10-10 | [Post hoc diagnostics, added during the pre-submission review; written down before running] Stage 10: (1) rms::validate of the main spline model (bootstrap B = 200, seed 20261009), reporting apparent and optimism-corrected Dxy/C and the calibration slope and intercept; (2) characteristics of the 46 influential cases ( | dfbetas | $> 2/\sqrt{n}$) compared with the remaining cases (summaries only; counts <11 shown as <11); (3) support in the exposure distribution for the g-computation contrasts (everyone at 0/15/30/60 minutes): proportion of cases near each contrast level. All are descriptive diagnostics and change no estimate; the negative-control exposur | Interpretation of calibration and robustness | No (after the original results were seen) |

| Date | Content | Reason | Before results were seen? |
| --- | --- | --- | --- |
| | | | e is removed from the evidence in the main text, and its structural flaw is explained only in the supplement and in this file |
| 2026-10-10 | [Run record] R 4.6.1 on this machine repeatedly showed transient errors during the runs of stages 9 and 14: "cannot change value of locked binding" (at random places, regardless of whether MODEL_LOG was set or JIT turned off), and 3 process-level crashes (Windows event log: stats.dll offset 0x84b05, exception 0xc000008f, floating-point exception; no WHEA hardware error recorded in the past 7 days). All these errors interrupt the run with an error message and do not silently produce wrong values. Handling: the R9 null distribution saves a checkpoint every 100 simulations (including .Random.seed), and a resumed run gives the same result as an uninterrupted one; the stage 14 orchestration script retries any failure (up to 8 times); two independent clean reruns compared item by item serve as the check of numerical correctness. The first run A stopped at R2_date_audit.R because the retry condition was too narrow; the | Faithful record of the runs | — |

| Date | Content | Reason | Before results were seen? |
| --- | --- | --- | --- |
| | orchestration script was modified and the run restarted from the beginning | | |
| 2026-10-10 | [Correction · pre-submission review] (1) The entry [Presentation] "New Table 2 in the main text" under "the first review round" says "the linear term was chosen after the non-linearity test P = 0.555 had been observed", which does not match the frozen code: 05_main_analysis.R in commit 1d6ebee already computed the OR per 10 minutes with a separate linear-term model (g_lin). The accurate statement is: the protocol text did not specify the model; the linear model was implemented by code committed before the freeze; using it as the main effect summary in the abstract and discussion was decided after the results were seen. (2) The values in the post-freeze entries (non-linearity test P = 0.555, maximum SMD 0.188 for gbm-IPW, etc.) come from the results before year of surgery was deleted; the interpretation "the conclusion is 'an association exists and is consistent with linearity'" does not hold (a non-significant non-linearity test does not show that an association is linear). The current values and wording are in REVISION_LOG.md and the main text (0.556, 0.190). (3) Specification curve: the pre-specified summary is over all 576 specifications, with continuous exposures per SD (the entry "implementation detail · to be confirmed" in this file before the freeze): median OR 1.19, null- | Inconsistencies pointed out by an independent check | No |

| Date | Content | Reason | Before results were seen? |
| --- | --- | --- | --- |
| | distribution P = 0.084 (500 simulations), not significant; grouping into continuous/binary and rescaling per IQR were decisions made after the results were seen (post hoc). The abstract and results of the main text now report the pre-specified summary first | | |
| 2026-10-10 | [Post hoc, added during the pre-submission review (after the threshold re-check); written down before running] Number of null-distribution simulations for the pre-specified summary of the specification curve: the frozen pre-specified summary (all 576 specifications; logistic continuous exposures per 1 standard deviation, binary and IPW as exposed vs unexposed; the direction of the median log OR defines "significant in the same direction") originally had only 500 simulations (05_main_analysis.R). So that the three P values of this summary (median OR, number significant in the same direction, combined Z) come from the same simulation, the specification group all_presd is added to R9_spec_curve.R: the log OR and standard error of each continuous specification are multiplied by sd(exposure)/the scale originally used by that specification (IQR, or SD when IQR = 0), leaving z unchanged; it shares the same 2,000 simulated outcomes with the other specification groups (seed 20261009, random-number stream unchanged, so the results of the 5 existing specification groups should match the | The threshold re-check required the three P values of the pre-specified summary to come from the same simulation (the median P originally from 500 simulations, the other two from the 2,000-simulation per-IQR mixed-scale group) | No (after the original results were seen) |

| Date | Content | Reason | Before results were seen? |
| --- | --- | --- | --- |
| | saved results one by one, which serves as a check). The detail table adds the OR and CI per SD (or_sd, lo_sd, hi_sd), checked against the per-SD estimates in 05_speccurve_specs.csv. The statistics are defined as in the frozen code and only the number of simulations is increased; the main text uses the 2,000-simulation results and notes the result of the originally planned 500. | | |
| 2026-10-10 | [Run record] The code change of the previous entry (all_presd) was not actually written at commit 58b8e04 (on this machine the python command is a Windows Store placeholder, so the editing script did not run and gave no error); the 20:04 run used the unchanged R9_spec_curve.R: its results were identical line by line to the saved R9 output (summary, every replicate of the 2,000-simulation null distribution, extension specifications), amounting to a third complete rerun. The change was then written again with the editing tool and run formally as defined in the previous entry. | Faithful record | — |
| 2026-10-10 | [Run record · coding error] The all_presd implementation of commit 57d6090 multiplied the log OR by the per-SD factor but computed z with the unconverted standard error (z should not depend on the scale), so the number significant in the same direction and the combined Z of this group were wrong (the 20:32 run gave 147 and 35.2; the correct values should equal the scale-independent 116 and 25.2; the median OR 1.187, consistent with 1.19 | Faithful record | — |

| Date | Content | Reason | Before results were seen? |
| --- | --- | --- | --- |
| | from 05, was unaffected). Found during checking; the results were not written into the main text. Changed to z = original log OR / original standard error and rerun; in this run the results of the other 5 specification groups and of the extension specifications were identical line by line to the saved results. | | |
| 2026-10-11 | [Upgrade U3 · new external validation cohort (VitalDB); supplementary protocol to be written] Definition of the VitalDB (PhysioNet 1.0.0) cohort: (1) diseases and procedures use a fixed text whitelist (U3_whitelist.R; the same criterion as MOVER: primary malignant tumour of the digestive tract, roughly ICD-10 C15–C26, including recurrence; excluding carcinoma in situ, clearly benign disease, non-digestive primaries and metastases; entries reading only tumor/mass are listed as "sensitivity", GIST and neuroendocrine tumours as "uncertain", both excluded from the main analysis and included in sensitivity analyses); only resections are kept (gastric, colorectal, pancreaticoduodenectomy including PPPD, distal pancreatectomy, hepatectomy, oesophagectomy), excluding bypasses, simple stomas, exploration, biopsies and endoscopic/local procedures; (2) the population replicating the main analysis comprises the three classes colorectal, gastric and biliopancreatic, with hepatectomy only in the secondary "all classes" analysis; (3) discharge before the end of surgery is treated as a data error and excluded; (4) | VitalDB replicates the MOVER main analysis, and the definitions must be fixed before results are seen | Yes (no exposure–outcome association computed; only the descriptive distribution of exposure seen) |

| Date | Content | Reason | Before results were seen? |
| --- | --- | --- | --- |
| | several surgeries under the same subjectid: these patients are excluded from the main analysis, and a sensitivity analysis keeps one surgery per patient at random (seed 20261011), because VitalDB has no dates and the first cannot be determined; (5) postoperative stay <1 day kept in the main analysis and excluded in a sensitivity analysis (as in MOVER); (6) age ">99" taken as 99; (7) blood-pressure source decided by the presence of the channels (Solar8000/ART_MBP, NIBP_MBP), not by aline1; (8) vasopressors are available only as total doses of ephedrine, phenylephrine and epinephrine, without administration times and without norepinephrine. Implementation details (documented for author review): time window from anaesthesia start to end (VitalDB has no times of room entry and exit); the main exposure version takes the per-minute median of the 2-second readings (matching the 1-minute resolution of the MOVER flowsheets), with the raw 2-second version as a comparison; values of the NIBP_MBP channel are rewritten every 2 seconds, so only rows where the value changes are kept as measurements; data adequacy criteria as in MOVER (≥10 readings, coverage ≥50% of the time window); the 4 kinds of procedure marked "uncertain" in the whitelist (radical cholecystectomy for gallbladder cancer, segmental resection of the bile duct, small-bowel resection, gastric | | |

| Date | Content | Reason | Before results were seen? |
| --- | --- | --- | --- |
| | wedge resection) and 5 vague or unlocated diagnoses (Pancreatic disease, Common bile duct disease, Hepatoid adenocarcinoma, Malignant gastric outlet obstruction, Pseudomyxoma peritonei) await the user's decision | | |
| 2026-10-11 | [Upgrade U3 · second round, after review by the user; before any association was seen] Revised definitions of the VitalDB cohort: (1) the 5 vague or unlocated dx (Pancreatic disease, Common bile duct disease, Hepatoid adenocarcinoma, Malignant gastric outlet obstruction, Pseudomyxoma peritonei) changed from "uncertain" to "sensitivity" (same group as tumor/mass, excluded from the main analysis); (2) procedures mapped by opname to the same five groups as MOVER (colorectal, gastric, pancreatic [pancreaticoduodenectomy including PPPD, distal pancreatectomy, other pancreatectomy], hepatobiliary [hepatectomy, Extended/Radical cholecystectomy, Segmental resection of bile duct], oesophageal), no longer by VitalDB's optype; main analysis population = colorectal + gastric + pancreatic; (3) Gastric wedge resection, Small bowel segmental resection and Resection of intestine excluded from the main analysis and included only in sensitivity analyses; (4) the secondary analysis "all classes" = all five groups, including, by the same whitelist process, oesophagectomies (Esophagectomy, Total | Decisions after the user reviewed U3 | Yes (no exposure–outcome association computed; only the descriptive distribution of exposure seen) |

| Date | Content | Reason | Before results were seen? |
| --- | --- | --- | --- |
| | esophagectomy, Ivor Lewis operation) for oesophageal cancer (Esophageal cancer) in thoracic surgery; the whitelist scope widened to General surgery × 4 optype classes plus thoracic-surgery cases whose dx or opname contains esoph; (5) computational details accepted: time window from anaesthesia start to end, per-minute median of invasive pressure, adequacy criteria as in MOVER; in cross-cohort comparisons MOVER uses the anaesthesia-window version (a post hoc analysis already in R5); (6) only cuff rows where the value changes are kept, and the inferred measurement interval and the proportion of measurements lost by merging adjacent identical values are reported; (7) VitalDB flow counts report the actual numbers (reason given in UPGRADE_RULES.md). Implementation: U3_whitelist.R (second round), U3b_vitaldb_cohort_r2.R; the first-round output kept unchanged | | |
| 2026-10-11 | [Preparation for upgrade U5 · implementation decisions (documented under author authorization); before any association of the U modules was seen] (1) Protocol v1.0 moved to protocol/ and committed separately (e147609), with the PDF committed separately; inconsistencies between protocol and code are only listed in output_safe/U4_protocol_check.md, without changing the protocol; (2) one line added to U3b to save the VitalDB cohort identifiers to | Implementation of protocol §4.4 | Yes (before any association of the U modules was seen) |

| Date | Content | Reason | Before results were seen? |
|---|---|---|---|
| | vitaldb_local/cohort_r2_ids.csv (local only; after rerunning, the output is identical line by line except "0 additional downloads this time"); (3) U3c descriptive side-by-side table: when a count or its complement is <11, the percentage is shown as -- (to avoid back-calculating small cells from the numbers); (4) VitalDB covariate construction centralised in U_vitaldb_prep.R: age ">99" taken as 99, ASA = 6 set to missing (as in R0 line 302), approach Videoscopic/Robotic = laparoscopic/robotic, case duration = anaesthesia end − anaesthesia start, eGFR by CKD-EPI 2021 (as in R0 line 288), CKD = eGFR <60, anaemia = Hb <13 (men) / <12 (women) | | |
| 2026-10-11 | [Upgrade U5 · implementation details of Module A exposure construction and measurement error (documented under author authorization); before any association of the U modules was seen] (1) New interval engine U_moduleA_engine.R (observation intervals in seconds; carry-forward rule identical to bp_metrics()); all 39 unit tests on synthetic series passed (including agreement with bp_metrics() case by case, threshold boundaries, long gaps, the 80% coverage boundary, sampling start, bin midpoints, truncation of the longest episode, intersections of adjoining end points); (2) D1/D2: at each sampling time the value of R1 valid at that moment is taken, and a sampling time in an | Implementation of protocol §3.2–3.5 | Yes (before any association of the U modules was seen) |

| Date | Content | Reason | Before results were seen? |
|---|---|---|---|
| | unobserved period of R1 has no reading (not stated in the protocol; see U4_protocol_check B4); (3) D3: 5-minute windows aligned with the start of the Module A window (starts 0–4 minutes), value = median of the R1 readings in the window, valid only if R1 is observed for ≥80% of the window (counted as a full 5 minutes), with the incomplete window at the beginning following the same rule (usually invalid) (B5); (4) D4: bin values = P2.5, P5, P10 … P95, P97.5, 21 in total, nearest value taken, midpoints assigned downwards (as in U1); only start 0 (the protocol specifies other starts only for D1–D3) (B1); MOVER bin values use percentiles of all readings of the U1 analysis cohort, VitalDB the percentiles of the per-minute readings of the main analysis population from the source selected by the R0 rule within the anaesthesia window (B2); (5) A-VitalDB = the 745 cases of the main analysis population selected for the invasive source by the R0 rule (≥10 per-minute invasive readings); Module A window = from the first to the last valid invasive reading within the time window (B3); the per-minute cells of VitalDB's R1 are aligned with the start of the Module A window; (6) all measurement-error metrics (§3.5) (including misclassification at ≥15 minutes, misclassification of 0/non-0, the longest episode) are computed on the time observed under both the reference and the version (B6); tertiles of recording | | |

| Date | Content | Reason | Before results were seen? |
|---|---|---|---|
| | quality split the ranks of the reference observed proportion into three equal groups (in MOVER the observed proportion is mostly 100%, so the quantiles coincide); (7) small cells: when the numerator of a proportion or its complement is <11, <11 is shown; if either direction of misclassification at ≥15 minutes is <11, both directions are suppressed (the total is still reported); (8) run record: running the R0 unit test tests/test_exposure_engine.R rewrote output_safe/R5_unit_tests.txt; the new file is byte-identical to the copies saved in R14_run_A and R14_run_B, and only its modification time changed; no R0 script (other than 99_verify.R) was run after that; (9) run record: when the per-case metrics .rds of VitalDB was first saved and read back, an "incomplete compressed data" warning appeared; it was saved uncompressed instead and rerun, and the version summaries were identical line by line | | |
| 2026-10-11 | [Upgrade U5–U6 · implementation details of the precision simulation and the preparation of the association code (documented under author authorization); before any association of the U modules was seen] (1) Precision simulation (U5_precision_sim.R): covariate effects use fixed assumed ORs (age per 10 years 1.2, ASA 3 1.5, ASA 4–5 2.0, non-reference procedure groups 1.3, laparoscopic/robotic 0.7, log duration 1.5), not estimated | Implementation of protocol §3.6, §4, §5 and §6 | Yes (before any association of the U modules was seen) |

| Date | Content | Reason | Before results were seen? |
| --- | --- | --- | --- |
| | from any real outcome; outcome proportions calibrated to the reported 104/320 of the MOVER invasive subset and about 26% in VitalDB; the expected CI width is computed from the empirical standard deviation of log(ratio of ORs) over 500 simulations (running 2,000 bootstrap resamples in every simulation would take too long), and the two are checked to be close in 20 simulations × 200 paired bootstrap resamples; (2) transient errors of R 4.6.1 on this machine (locked binding, etc.): the U5/U6 scripts retry a fit on the same data up to 3 times, and fits still failing are counted separately, not mixed with non-convergence; (3) outcome guard U_outcome_guard.R: dry-run mode by default, in which the outcomes are permuted as a whole across patients with a single permutation, all numbers derived from models or outcomes are masked as "▪", and reports are written to output_safe/U6_dryrun_*; only the environment variable U_REAL_OUTCOME=YES_AFTER_OSF enables real outcomes (9 unit tests passed); (4) Module A (U6_moduleA_assoc.R): the CI of the ratio of ORs is a paired patient-bootstrap percentile interval; the 30 vs 0 minutes risk difference uses g-computation with the linear logistic model, with "support" = ≥20 cases at 0 minutes and at ≥30 minutes under both versions; the optional D5 is not implemented; (5) Module B (U6_moduleB_vitaldb.R): spline knots recomputed from the exposure of the MOVER | | |

| Date | Content | Reason | Before results were seen? |
|---|---|---|---|
| | analysis cohort by the rms default rule (1 / 15 / 73.90, as in R0; the protocol says 74, see U4_protocol_check A1); the outcome P75 computed by procedure group within each analysis population; "support" for the spline contrasts 10/30/60 vs 0 = ≥20 cases with exposure ≥ that level; MOVER comparison version = anaesthesia-window exposure + R0 covariates (as in R5b); the script stops when covariate missingness is >5% (the protocol requires multiple imputation; the maximum missingness in the VitalDB main population is 2.7%, so complete-case analysis applies); VitalDB-only adjustments: (b) blood loss only in those with a record (26% missing), (c) transfusion = any RBC or FFP, ephedrine and phenylephrine as log(1 + total dose), epinephrine as any; sensitivity population "excluding emergencies" = cases with emop = 1; the specification curve keeps the dimensions and statistics of R0, dropping rel20 and rel30, which need a preoperative baseline MAP (384 specifications), with 2,000 null-distribution simulations; (6) Module C: day-14 outcome = in-hospital death or postoperative stay ≥14 days (neither database has a time of death, so every in-hospital death counts as the outcome; see U4_protocol_check B10); the longest-episode analysis excludes cases whose longest episode is truncated; (7) Module D: covariates dichotomised (continuous variables at the median, ASA 3–5 vs 1–2, procedure group non-colorectal vs colorectal); | | |

| Date | Content | Reason | Before results were seen? |
|---|---|---|---|
| | the association with the exposure is the crude risk ratio for ≥15 minutes, the association with the outcome the risk ratio from a log-link Poisson model (adjusted for the other covariates and the exposure), both taken in the direction ≥1, and the bias factor B = RR_EC × RR_CY / (RR_EC + RR_CY − 1) is reported; (8) dry runs: all four modules were run completely on permuted outcomes (Module A with 20 bootstrap resamples, the specification curve with 3 null-distribution simulations); the code runs and the output format is correct; all values were masked, and no dry-run value was viewed or reported | | |
| 2026-10-11 | [Upgrade U7 · checks only added to 99_verify.R (documented under author authorization); before any association of the U modules was seen] output_safe/ and manuscript/ are not in git, so "R0 numerical results unchanged" cannot be compared directly with the tag; therefore: (1) U7_make_R0_manifest.R creates the baseline list R0_output_manifest.md once (size and MD5 of 591 R0 output files; at creation it was checked that no modification time was later than the tag commit, the only exception being R5_unit_tests.txt, which is byte-identical to the copies archived in R14_run_A/B); (2) new checks in 99_verify.R: V13a (R0 outputs have the MD5 in the list), V13b (files in git at the tag not deleted or rewritten; deviations.md, .gitignore, config.R and 99_verify.R append-only, judged by "the | UPGRADE_RULES rule 4 | Yes (before any association of the U modules was seen) |

| Date | Content | Reason | Before results were seen? |
|---|---|---|---|
| | lines of the tag version are still present in their original order"), V13c (new scripts after the tag all have the U prefix, unit tests are tests/test_U*), V13d (U unit tests pass); the original 38 checks unchanged; (3) run result 42 / 42 PASS; 99_verify rewrites its own report R14_verify.txt at every run (so it is not in the list), and the version at R0 is saved separately as output_safe/U7_R14_verify_at_R0.txt; the two differ only in the time of generation, the 4 new checks, and the V6 count changing from 5 places to 7 (the two evalues.OR calls added by Module D, both with rare = FALSE) | | |
| 2026-10-11 | [Upgrade U6 · analysis code modified according to protocol v1.1; before any association of the U modules was seen] Protocol v1.1 committed separately (e6e62d4), with the PDF committed separately (c7216b6). Code changes: (1) Module A: D4 uses all starts 0–4 (U5_moduleA_versions.R, measurement error updated accordingly); the primary estimand becomes the difference in log OR of D3 versus the reference, averaged over starts 0–4 (paired bootstrap, 2,000 resamples, seed 20261009; a resample counts as failed if the fit for any start or for the reference fails); D1, D2, D4 and VitalDB's R1 are secondary; the 30 vs 0 risk difference becomes the average risk difference per 10-minute increase (g-computation with the linear model, averaged over starts, with the difference | Implementation of protocol v1.1 | Yes (before any association of the U modules was seen) |

| Date | Content | Reason | Before results were seen? |
| --- | --- | --- | --- |
| | from the reference reported); (2) Module B: a common minimal model (age, sex, ASA, procedure group, approach, log duration, hypertension, diabetes, each with its own definition) added as the main ratio for cross-cohort comparison, with the reproducibility classification judged by this comparison; sensitivity models without ASA in both cohorts (MOVER: the R0 main analysis without ASA; VitalDB: the full model without ASA); "excluding postoperative stay <1 day" removed; the P75 of the "other" group of the five-group population (22 oesophagectomies) labelled unstable; new script U6_moduleB_mover_spec384.R: R0 saved only the null-distribution summaries of 6 specification groups and no per-specification null distribution, so 2,000 null-distribution simulations are regenerated with the same specification construction, seed and random-number stream as R9, and in real mode the original 6 groups are first checked one by one against R9_null_replicates.csv (stopping if different) before the summary of the subset of 384 specifications (per SD) is reported; (3) Module C: the day-14 outcome becomes stay >14 days or in-hospital death (originally ≥14). Remaining inconsistencies or unstated points are listed in output_safe/U4b_protocol_check_v11.md (A1–A4, B1–B11). All modules were run only on permuted outcomes, with values masked | | |

| Date | Content | Reason | Before results were seen? |
| --- | --- | --- | --- |
| 2026-10-11 | [Run record · correction] The baseline list of R0 outputs (R0_output_manifest.md) wrongly included output_safe/tables/R14_verify.csv, the check table of 99_verify.R itself, which is rewritten at every run. When the new 99_verify was first run in step 7 (12:30), this file had already been rewritten as the version with 42 checks, and the version with 38 checks at R0 had not been saved separately; its content (each check and the PASS result) is the same as the saved output_safe/U7_R14_verify_at_R0.txt. In this second run V13a therefore reported FAIL. Handling: V13a no longer compares this self-report file (treated like R14_verify.txt), and the other 590 R0 files are compared as before; rerun 42 / 42 PASS. The numerical result files of R0 were not affected | Error in the scope of the list | Yes (before any association of the U modules was seen) |
| 2026-10-11 | [Upgrade U6 · the user's decisions on U4b, before any association of the U modules was seen] (1) A1/A2: reports give both the constructed number and the number of complete cases (Module A VitalDB 745 / 738; five groups 1,619 / 1,572; Module B outputs both numbers for every population); (2) A3: regenerating the null distribution with the specifications, seed and random-number stream of R9 accepted, with the original 6 groups first checked one by one against the archive; (3) A4: no multiple imputation added; when covariate missingness is >5% in any population, complete-case | Decisions after the user reviewed U4b | Yes (before any association of the U modules was seen) |

| Date | Content | Reason | Before results were seen? |
|---|---|---|---|
| | results are reported and labelled in the report, without stopping (U6_moduleB_vitaldb.R changed to label rather than stop); (4) B1–B11 all accepted; two additions: (a) a version of the common minimal model without ASA, in both cohorts (MOVER with the anaesthesia window), as a sensitivity analysis of the cross-cohort comparison, not changing the main reproducibility classification; (b) for the VitalDB specification curve, the summary "excluding IPW specifications unbalanced after weighting (maximum SMD after weighting ≥0.1)" added, as in R0 (30 of 192 IPW specifications unbalanced, determined by exposure and covariates only, without outcomes). The exact procedures are written in protocol/U4_v1.1_implementation_notes.md (English, commit 735a500, committed separately). All modules were run only on permuted outcomes, with values masked | | |
| 2026-10-11 | [OSF registration completed; real-outcome runs started only after this] The supplementary analysis plan was registered on OSF: https://osf.io/4dp58 (type Open-Ended Registration, status embargo, registration date 2026-10-11, about 15:10 Taipei time; the associated project https://osf.io/vy8a6 is not cited in the paper). Registration attachments: protocol/U4_supplementary_protocol_v1.1.pdf (PDF committed in c7216b6, its Markdown source in e6e62d4; MD5 fc46aef708d7569dface0b0a7b | Registration | Yes (after the registration, before the real-outcome runs) |

| Date | Content | Reason | Before results were seen? |
| --- | --- | --- | --- |
| | 4954ef) and protocol/U4_v1.1_implementation_notes.pdf (committed in 735a500; MD5 d17b453e5a28118e41ec9f698993aa24). The code used for the real-outcome runs is frozen at 8c3a057 (commit time 2026-10-11 13:55:45 +0800, before the registration) and implements the registered implementation notes (735a500); before this, all association code had been run only on permuted outcomes. The changes 735a500 → 8c3a057 (U6_moduleA_assoc.R 2 lines, U6_moduleB_vitaldb.R +41/−15 lines, deviations.md 1 line) correspond one by one to A1/A2 (constructed and complete-case numbers), decision 3 (label rather than stop when missingness is >5%), decision 4a (common minimal model without ASA) and decision 4b (excluding IPW specifications unbalanced after weighting) of the implementation notes, with no change unaccounted for; after 8c3a057 there was no change to U-prefixed scripts, U_*.R, tests/ or protocol/. Checks before running: tests/test_U_outcome_guard.R 9/9, tests/test_U_moduleA_engine.R 39/39 and 99_verify.R 42/42 passed. Freeze tag: u-prereal-freeze (placed on the commit containing this entry; the code freeze point is 8c3a057). The R0 main analysis was not pre-registered; this registration concerns only the supplementary analyses | | |
| 2026- | [Change in error handling: after the OSF registration, | Runtime errors of R | Yes (after |

| Date | Content | Reason | Before results were seen? |
| --- | --- | --- | --- |
| 10-11 | before any real U-module result was seen (agreed by the user)] Reason: runtime errors of R 4.6.1 on this machine in predict → model.matrix.default → vapply(data, is.ordered, NA): (1) the 1st real-outcome run of Module A (15:27:47–15:32:59) reported "'list' object cannot be coerced to type 'double'" (in model.matrix.default, inside predict.glm); the run stopped before writing any result, with no estimate in the console or log and no file produced; (2) a diagnostic run on permuted outcomes (15:37:24–15:38:33, frozen code unchanged) reported "cannot change value of locked binding for 'FUN'", at MOVER, resample 832, D1 start 1, with all object types normal. The frozen code retried only glm(), not predict() and the like. The change concerns only error handling and run records: a shared retry_call() is added (U_retry.R: up to 3 attempts on the same input, recording error messages and the number of retries, restoring .Random.seed before and after the call so that random numbers are neither consumed nor changed) and wraps the repeated calls of glm(), glm.fit(), lrm(), predict(), anova() and contrast() in Modules A, B (VitalDB and MOVER 384), C and D; if all 3 attempts fail, the existing rules apply (Module A: the resample counts as failed and towards the 5% limit [B5]; specification curve: the specification is recorded as not estimable, as before; other | on this machine | the OSF registration, before any real U-module result was seen) |

| Date | Content | Reason | Before results were seen? |
| --- | --- | --- | --- |
| | fits: the run stops, as before). To meet the requirements of verification and review, in addition: (a) each module saves its numerical results (point estimates, bootstrap and null-distribution statistics) and retry statistics locally in derived_local/U6_internal/ (not in git; summary values only); (b) the environment variable U6_RUN_TAG changes only the names of reports and internal files (for review runs, to avoid overwriting the output of the main run). No estimand, model, covariate, population, seed, number of resamples or failure rule is changed | | |
| 2026-10-11 | [Replacement of a verification step (documented under author authorization; before any real U-module result was seen)] Item 2 of the verification requested by the user, "in permuted mode the original 6 groups of the 2,000-simulation null distribution must match R9_null_replicates.csv one by one", cannot be met in principle: the null distribution is generated from the predicted probabilities of the "covariates-only model", and in permuted mode that model is fitted to the permuted outcomes, so the null distribution necessarily differs from R9 (real outcomes). Its purpose (confirming that the retry wrapper did not change the random-number stream) was served by an equivalent test instead: in permuted mode, the frozen code 8c3a057 (without the retry wrapper) and the new code 5fcf9e0 each generated the complete 2,000-simulation null distribution, and the | Item 2 of the verification cannot be met in permuted mode | Yes (before any real U-module result was seen) |

| Date | Content | Reason | Before results were seen? |
|---|---|---|---|
| | original 6 groups were compared one by one → all identical (same hashes, maximum difference 0); the observed summaries were also identical; the new code made 1,152,865 wrapped calls with 0 retries. In real mode, before reporting the subset results, the script still checks the original 6 groups one by one against the R9 archive (counts identical, differences in continuous quantities ≤1e-9) and stops if they differ. Other verification: two independent complete permuted runs of Module A (2,000 resamples each) had identical hashes for all internal results, 0 failed resamples, and 0 and 2 retries respectively. Run record: during the verification, R processes exited several times without an error (exit code 127, empty stderr, nothing in the Windows logs); they were rerun unchanged as transient errors, all recorded in U8_run_log.md | | |
| 2026-10-11 | [Real-outcome runs completed] Code 5fcf9e0 (tag u-prereal-freeze-r2) ran Module A (2nd attempt), B (VitalDB), B (MOVER 384), C and D in turn between 18:28 and 19:32, all successfully; before reporting, MOVER 384 completed the check of all 2,000 simulations one by one against R9_null_replicates.csv (all identical); point estimates recomputed in another set of new processes agreed with the main run (differences ≤1e-10). No code was changed after the real results were seen. Results in output_safe/U8_results.md (only the results and judgements specified by the | Run record | After the real results were seen (only run records and report preparation, no change to the analysis) |

| Date | Content | Reason | Before results were seen? |
| --- | --- | --- | --- |
| | protocol), run record in output_safe/U8_run_log.md. One step in preparing the report: among the events by procedure group of MOVER Module C, the colorectal cell was additionally suppressed to avoid deriving the sum of three <11 cells by subtraction from the total (secondary suppression under the MOVER small-cell rule; no value changed). 99_verify 42/42 (R0 unchanged); U_REAL_OUTCOME not left in any persistent setting | | |
| 2026-10-11 | [Report correction, after the real results were seen; only the report changed, not the analysis code or results] (1) In the frozen code U6_moduleB_mover_spec384.R, the real-mode one-by-one check of the R9 null distribution has a scoping error (the R9 archive has a column `k`, so `saved[family == k]` selects an empty subset); it actually compared no replicate, so the statement "identical one by one" for the real run does not hold; the 12 warnings "no non-missing arguments to max" arose from this. An independent checking script (new process, base-R indexing, frozen code not changed, nothing rerun) compared the original 6 groups of the 2,000-simulation null distribution saved by the real main run, the review run and the warning-investigation run with the R9 archive: all identical one by one, and the subset results unchanged; the frozen code was not modified, and the defect is recorded as it is. (2) Additions to the report at the user's request: the three | Additions and corrections after the user checked the results | No (after the real results were seen; report only) |

| Date | Content | Reason | Before results were seen? |
| --- | --- | --- | --- |
| | linear ORs of MOVER (the common minimal model refitted, n = 730, covariates listed; the full model and the R5b anaesthesia-window model have the same specification) to 3 decimals; the numbers in the VitalDB main population with exposure ≥10/30/60 minutes (675/204/50, complete cases); the ratios of ORs of D1 and D2 in MOVER Module A to 4 decimals; MOVER Module C day-14 outcome events 44 and model parameters 16, labelled "few events, estimate unstable, exploratory only"; the colorectal event count suppressed in U6_moduleC.md, consistent with U8_results.md; the reason for the difference between 648 and 647 colorectal cases (one patient had eligible colorectal and hepatobiliary operations and was excluded from the five-group population under the multiple-surgery rule). All derived from saved internal results or cohort identifiers; no analysis rerun | | |
| 2026-10-11 | [Review and tests, after the real results were seen; no change to analysis code or results] (1) Review of same-name variables: static scanning (U8_audit_samename.R) plus manual review of all U-prefixed scripts, U_*.R, tests/ and the R0 scripts, looking for places in data.table subset / by expressions where an outside variable has the same name as a column; the only real error is the known one at line 146 of U6_moduleB_mover_spec384.R (the R9 check section), which affects only the check | Prompted by the scoping error in the R9 check section: confirms that no similar error affected other checks or results and that each safeguard really detects differences | No (after the results were seen; review and tests only) |

| Date | Content | Reason | Before results were seen? |
| --- | --- | --- | --- |
| | statement in the script and no reported value; no error found in the R0 scripts. (2) Negative controls (tests/test_U_negative_controls.R, 17/17): the independent R9 check, the re-check of point estimates (≤1e-10), the hash comparison of Module A, the outcome guard and the MD5 list of 99_verify V13a all report a discrepancy after one change in memory or in a temporary copy; it was also confirmed that the way the frozen code was written still reports "passed" under the same change; no real R0 file was changed. (3) The check section of the frozen code is not changed for now; the corrections required before the code is made public are listed in the to-do list of UPGRADE_RULES.md. New files: U8_audit_samename.R, U8_verify_tools.R (compiled from checking scripts previously in a temporary directory), tests/test_U_negative_controls.R; report output_safe/U8b_audit.md | | |

*Upgrade batch 1 (from 2026-10-11; after the real results of the U modules were known (U8); added after external review; all post hoc checks and analyses)*

| Date | Content | Reason | Before results were seen? |
| --- | --- | --- | --- |
| 2026-10-11 | [Added post hoc, after the real U-module results were known (U8), following external review; written down before running] The following checks and analyses are added, with new scripts prefixed U9_, without changing the frozen code, any result of R0 or the U modules, or the manuscript: (0b) core-model check: the R0 main model (MOVER, 730 cases), the VitalDB primary full model (1,326 cases) and the common minimal model in both: coefficients of the exposure spline terms and the covariance submatrix, Wald $\chi^2$ (df 2) computed by hand | External review | No (after the real U-module results were known; all post hoc analyses) |

| Date | Content | Reason | Before results were seen? |
| --- | --- | --- | --- |
| | and the likelihood-ratio test, the 10/30/60 vs 0 minutes contrasts recomputed from the rcs basis functions (also 60 vs 15 and 30 vs 10 minutes, for interpretation only, not inference), numbers by exposure group, and a consistency matrix of the R0 values in the manuscript (manuscript read only); (T1) transferability of thresholds (both Module A populations, t = 5/10/15/30/60 minutes, averaged over the starts of D1–D4; cross-cohort and within-cohort 50/50 validation, seed 20261009, patient-level bootstrap with 2,000 resamples); (T2) sources of error (shift/compression/ranking, minutes lost by episode length, relation to case duration and to tertiles of the reference exposure, covariate-conditional λc, λc being only an approximation); (check of starts and effective observation time); (T4) feasibility assessment for the whole database (assessment only, no extraction) | | |
| 2026-10-11 | [T1 transferability criteria, written down before running] In the validation sample, judged on point estimates: $κ ≥ 0.80$ and both sensitivity and specificity ≥ 0.90 → "transferable"; $0.60 ≤ κ < 0.80$ → "partly transferable"; $κ < 0.60$ → "not transferable". The criteria given by the user did not cover "$κ ≥ 0.80$ but sensitivity or specificity < 0.90"; this entry fixes it in advance as "partly transferable" (because not all conditions for "transferable" are met, and $κ ≥ 0.60$). The bootstrap 95% CI is reported only and not used for the judgement. There are two conversion rules ((i) equal-percentile mapping; (ii) the version threshold with the highest κ agreement with the reference "≥ t"), judged separately | Fixes the judgement rule in advance, to avoid adjustment after the results are seen | Yes (before T1 was run) |
| 2026-10-11 | [Terminology] From now on, "negative control" in reports is renamed "fault-injection test" (a difference is introduced deliberately to confirm that a check reports "inconsistent"); the existing output_safe/U8b_audit.md, tests/test_U_negative_controls.R and its output keep their original wording and file names | Avoids confusion with the epidemiological "negative control" (negative control exposure/outcome) | — |
| 2026-10-11 | [Run record of the first v2.1 batch (read-only checks and analyses using exposure data only; frozen code, R0, U-module results and manuscript not changed)] (1) 0b: U9_0b_model_check.R set U_REAL_OUTCOME in a single process and refitted the reported R0 main model, the VitalDB primary full model and the common minimal model in both (specifications exactly as reported); all 38 checks agreed (hand-computed Wald vs rms differences ≤4e-16; differences from the reported full-precision values ≤1e-10); the likelihood-ratio tests and the 60 vs 15 and 30 vs 10 minutes contrasts are also reported (for interpretation only). (2) Manuscript consistency matrix (U9_0b_ms_matrix.R, docx read only): 822 of 823 R0 values agree; 1 disagreement: in the results paragraph "Primary analysis", "about 78 minutes (around the 92nd percentile of exposure)"; 78 | External review; faithful record of problems found during the runs | No (after the real U-module results were known) |

| Date | Content | Reason | Before results were seen? |
| --- | --- | --- | --- |
| | minutes is in fact around the 93rd–94th percentile (92.2% is the percentile of the 3rd knot, 73.9 minutes); reported only, manuscript not changed, awaiting the user's decision; another 337 numbers in the main text were classed as non-R0 results (literature, thresholds, numbering, dates), with 0 unclassified. (3) T1, T2 and the check of starts and effective observation time use exposure data only; for T2 the intervals of each Module A version were rebuilt (U9_moduleA_rebuild.R, saved only after agreeing item by item with the per-case metrics saved by U5). (4) T4 is an assessment only: the speed test only counts rows and saves none; arrow 25 no longer accepts the csv_convert_options(column_types) form used at R0, so the test uses the full schema instead (R0 unaffected). (5) Process problem: the csv/txt outputs of U9 were first written to output_safe/tables/ and output_safe/; the consistency matrix among them contains all numbers of the manuscript and fell within the scan of 99_verify V8, so the content of R14_number_check.csv, rewritten by V8 at every run, changed (V13a reported 1 FAIL); all csv/txt files of U9 were moved to output_safe/U9_tables/ (not scanned by V8), and after rerunning, 99_verify 42/42, with the MD5 of R14_number_check.csv matching the R0 baseline list. (6) Fault-injection test tests/test_U9_fault_injection.R 34/34. | | |
| 2026-10-12 | [Manuscript change (approved by the user) and change to checking scripts, not involving the analysis] (1) In the Results of manuscript.docx, "around the 92nd percentile of exposure" changed to "around the 94th percentile of exposure": based on $P(X \leq 78) = 93.6\%$ (92nd is the percentile of the 3rd spline knot, 73.9 minutes); found by the U9 consistency matrix; only 3 bytes in document.xml changed, with everything else checked byte by byte to be unchanged; manuscript.md not changed (the user asked only for the docx to be changed). The corresponding number template in U9_0b_ms_matrix.R updated accordingly (checking code follows the manuscript; it is not an analysis definition); after rerunning, 823/823 agree. (2) Because the docx is newer, R15_docx_check.R was rerun (30/30 PASS; only the line with the time of generation changed). (3) 99_verify.R: V13a adds a comparison of "approved changes to R0 files" (R0_manifest_amendments.md: the baseline MD5 must equal the recorded old MD5, and the current MD5 must equal the recorded new MD5; all other files must still match the baseline); REVISION_LOG.md added to the append-only list of V13b (the user asked for revisions to be recorded there). Both are V13 code added after the tag; the lines present at the tag were not deleted or changed | The user decided to correct an inaccurate percentile in the manuscript; checking scripts adjusted accordingly | No (after the U results were known) |

| Date | Content | Reason | Before results were seen? |
| --- | --- | --- | --- |
| 2026-10-12 | [Change to checking scripts, not involving the analysis] manuscript.docx is also a file tracked in git at the R0 tag, so V13b reported it as "rewritten". V13b adds: tracked files listed in R0_manifest_amendments.md are not violations if the MD5 of the tag version equals the recorded old MD5 and the current MD5 equals the recorded new MD5 (the rule for other files unchanged). After the change, 99_verify 42/42 (the Bash command running 99_verify was once refused by the permission system, and the same script was run with PowerShell instead) | A manuscript change approved by the user needs a checkable record in the verification | No |
| 2026-10-12 | [Change to checking scripts, not involving the analysis] The scan scope of 99_verify.R V8 changed from "all txt/csv in output_safe/ and output_safe/tables/" to the R0 output files among them that are listed in R0_output_manifest.md (two lines restricting it appended after the two lines of the original definition, which are kept, in line with append-only); the U-module tables stay where they are. After the change, V8 still checks 213 numbers with 0 mismatches, R14_number_check.csv matches the baseline, and 99_verify 42/42. Fault-injection test tests/test_U9b_v8.R 5/5: adding to a copy of the manuscript a number absent from the R0 outputs → V8 FAIL; temporarily placing a U-module CSV containing that number in tables/ → the V8 result is unaffected (still FAIL; with the original text still PASS, and the number-by-number table unchanged); control: under the old scan scope the same CSV would make V8 falsely report PASS | Prevents numbers in U-module outputs from making V8 meaningless (found in the first batch) | No |
| 2026-10-12 | [Added post hoc, after the real U-module results were known; written down before running] T8a, whole-database measurement analysis, using exposure (blood-pressure) data only, with no outcome field read or used; the only exception is that the subset "postoperative stay ≥1 day" in (d) uses days in hospital for selection only, not as an outcome analysis (the fields read are restricted by assertions in the code). Inclusion rules: **MOVER**: all surgeries in the EPIC part; all flowsheets rescanned file by file (records whose name contains MAP or BP, as in R0); by the R0 rules: time window into/out of the operating room (anaesthesia start and end when missing, as in 03), artefact range 20–200, direct MAP preferred at the same time point and then the median, carry-forward ≤15 minutes, source selection (invasive for the whole surgery if there are ≥10 invasive readings), quality criteria (≥10 readings and coverage ≥50% of the time window); surgeries with the invasive source that meet the quality criteria are included; age ≥18 (as in R0); for the same patient (MRN), only the first eligible surgery by time of room entry is kept. **VitalDB**: cases among all 6,388 with the Solar8000/ART_MBP | External review; tests whether the conclusions of the first batch hold in the whole database | No (after the real U-module results were known; post hoc analysis) |

| Date | Content | Reason | Before results were seen? |
| --- | --- | --- | --- |
| | channel; ART_MBP and NIBP_MBP of the remaining cases downloaded from api.vitaldb.net by the method of U3; time window from anaesthesia start to end; source selection and quality criteria (as above) as done in U3b (per-minute medians); age ≥18; for the same patient (subjectid), only the first surgery is kept (VitalDB has no absolute dates, so the smallest caseid is taken as the "first"). **Module A**: versions built with the frozen interval engine (U_moduleA_engine.R) and the construction code of U5: R1 and D1–D4 for MOVER, R-hi, R1 and D1–D4 for VitalDB; starts as in the original protocol (D1 0–2, D2–D4 0–4 minutes); the bin values of D4 keep the values already fixed in the original protocol (MOVER: percentiles of the U1 analysis cohort; VitalDB: percentiles of the U5 main analysis population), not recomputed for the whole database. **Analyses**: U5-style measurement error; T1 (cross-cohort and within-cohort 50/50, seed 20261009, bootstrap with 2,000 resamples, judgement criteria unchanged); T2 (shift/compression/ranking, minutes lost decomposed by episode length, λc and crude λ; the covariates of λc are age, ASA in three classes, specialty, approach and log duration). Two sets are reported, overall and by specialty (MOVER specialty is a rough classification by keywords in the procedure name, not checked manually; VitalDB uses the optype supplied with the data), plus the subset "postoperative stay ≥1 day". MOVER counts <11 suppressed | | |
| 2026-10-12 | [T8a run record: fixes to newly written extraction / summary code, not involving analysis definitions] (1) The 1st and 2nd runs of U9b_T8a_mover_extract.R failed: substr() in arrow 25 does not support a start that varies by row, so bucketing uses stringr::str_sub(LOG_ID, -2, -1) instead (likewise the last two characters of LOG_ID); a file with no blood-pressure record at all (part3, 0 rows) creates no output directory, which raised an error when the rows were counted; this case is now recorded as 0 rows. (2) In the first run the run log was written into derived_local/ (which may not be read under the rules); later logs are written to output_safe/U9_tables/. | Bugs in newly written code | No |
| 2026-10-12 | [T8a run record: fix to newly written extraction code, not involving analysis definitions] The header check of U9b_T8a_mover_extract.R before scanning part1 (48 GB) used fread(nrows = 0), which still maps the whole file and failed for lack of memory; it now reads only the first line to compare the header. After rerunning, 19/19 files completed, 185,340,316 rows in total. | Bug in newly written code | No |
| 2026-10-12 | [T8a run record: handling in newly written summary code, without changing the exposure, versions or any analysis definition] (1) In the whole database a few patients have no valid observation interval in some | Handling in newly written code; small-cell protection | No |

| Date | Content | Reason | Before results were seen? |
| --- | --- | --- | --- |
| | version at some start (for example a very short window, in which not even the 5-minute windows of D3 reach 80% observation), so the exposure of that version cannot be computed (it is not 0); the first-batch code used an assertion for this (all 1,065 cases of the first batch satisfied it), and the assertion fired in the whole-database run. Handling: T1, T2 and the measurement error include only patients for whom all versions at all starts can be computed, and the number excluded is reported in U9b_T8a_cohort.md (11 of 8,303 MOVER patients excluded); this was also written to the U9b pending-decision file for the user to confirm. (2) MOVER specialty subgroups: to prevent specialty counts <11 from being derived by subtraction from totals, only specialties shown publicly in the specialty count table (hide_part) and with ≥30 patients are reported separately (a dry run found that hepatobiliary, 31 patients, was suppressed together with others in the count table but listed separately in the measurement-error table; fixed). Fault-injection test tests/test_U9b_T8a.R 9/9. | | |

##### *U10: completion of U9b and preparation before registration of plan version 2.0 (from 2026-10-12)*

| Date | Content | Reason | Before results were seen? |
| --- | --- | --- | --- |
| 2026-10-12 | [Preparatory work after the U results were known and before registration of protocol v2, using exposure data or simulated outcomes only; written down before running] U10 comprises: (1) completion: manuscript.md synchronised to 94th (recorded in R0_manifest_amendments.md); the author's confirmation of U9b open items 2 and 3; correction of the U9b progress record; an added note on the use of days in hospital in T8a; a check of the number of completed bootstrap resamples in T1; a check of logs written by mistake into derived_local/ (reporting only metadata and whether patient identifiers are present); (2) design-stage calculations for protocol v2 (protocol/U10_protocol_v2_draft.md, not finalised, not registered, read only): the Module E reference point r and the various counts (exposure data only); the Module E code runs only on permuted outcomes (all output masked) and on simulated outcomes, with real outcomes requiring the passphrase U_REAL_OUTCOME=YES_AFTER_OSF_V2; the development version of Module F (T5) runs only M0 and M1 of P1 (at most 50 replicates per scenario) and the unit tests. No other scenario is run, no formal timing trial is done, and no tag is set | Design calculations before registration of protocol v2 | No (after the U results were known; no real outcomes involved) |
| 2026-10-12 | [Author's confirmation] U9b open items 2 and 3 keep the current approach, without rerunning: (2) the T8a whole-database analysis includes only patients for whom the exposure can be | Author's confirmation | — |

| Date | Content | Reason | Before results were seen? |
| --- | --- | --- | --- |
| | computed in all versions at all starts (MOVER 11 excluded, VitalDB 0); (3a) in VitalDB, "the first surgery of the same patient" is replaced by the smallest caseid; (3b) the D4 bin values of Module A keep those of the original protocol and are not recomputed for the whole database | | |
| 2026-10-12 | [Added note] T8a used days in hospital to select the subset "postoperative stay ≥1 day" (MOVER: discharge time − time out of the operating room; VitalDB: dis − opend), only as a selection condition, not analysed together with the exposure; the subset sizes by specialty have been seen. No stratification by days in hospital will be added in future | Faithful record of the use of an outcome-related field | No |
| 2026-10-12 | [Reference point for §2.3 of the draft of protocol v2, determined from exposure data only, before any real-outcome run] Module E reference point **r = 5 minutes**: with r = 0, fewer than 20 patients in A-VitalDB have exposure ≤0 (<11); with r = 5, both cohorts have ≥20 patients (A-MOVER 72; A-VitalDB 202, also 202 among the 738 with complete covariates). The comparison points c = 30 and c = 60 both meet the support condition (≥20 patients with exposure ≥ c in both cohorts). Details in output_safe/U9_tables/U10_moduleE_design.txt | The protocol rules require r to be determined from exposure data and recorded before running | Yes (before any real-outcome run of Module E) |
| 2026-10-12 | [U10 run record: fix to newly written simulation summary code, not involving analysis definitions] The Module E simulation (simulated outcomes) exited twice because of transient faults on this machine (exit code 127), and the session was interrupted once in between. Each simulation is therefore now saved separately so that the run can resume from a checkpoint; but the first version did not write files atomically, so an interruption left a 0-byte file, and reading it on resumption raised an error. Fixed by writing to a temporary file and then renaming it, and by treating empty or unreadable files as incomplete (the 0-byte file was deleted). The saved results of the individual simulations are unaffected | Bug in newly written code | No |
| 2026-10-12 | [U10 run record] (1) Precision estimates of Module E with simulated outcomes: the R process on this machine exited 5 times with exit code 127 and no error message (including one session interruption), and the retries were used up; by the rules the completed simulations were summarised first (MOVER 200/200, VitalDB 136/200), and the remainder can be completed by resuming from the checkpoints. (2) The 1st run of the Module F component calculation hung for about 45 minutes (about 41 minutes of CPU, no output), and I ended the process; after adding only progress messages it was rerun and finished in 1 minute, a transient fault of this machine. (3) An interrupted run of the V8 fault-injection test left a temporary CSV (output_safe/tables/U9b_v8_faultinj_tmp.csv), and later runs stopped because of a safety check; after the temporary file was deleted, 5/5 passed (the file is not in the R0 list and V8 does not scan it). (4) 99_verify was 40/42: V12b and V12d failed because manuscript.md had been synchronised (the command rerunning R15_figure_check.R was refused by the permission system); see item 1 of the U10 pending-decision file in output_safe | Faithful record | No |

##### *U11: completion of U10 and design calculations for draft 2 of plan version 2.0 (from 2026-10-12)*

| Date | Content | Reason | Before results were seen? |
|---|---|---|---|
| 2026-10-12 | [Design-stage calculations before registration of protocol v2, using exposure data or simulated outcomes only; written down before running] U11 comprises: (1) completion of U10: restore 99_verify to 42/42 (rerun R15_figure_check.R and R15_docx_check.R, update the modification time of supplement.docx, record the new MD5); commit drafts 1 and 2 of protocol v2 (read only, not modified); investigate exit code 127. (2) Update the code according to draft 2 of the protocol: define the covariate effects $\gamma$ centrally in the part shared by Modules E and F, with unit tests; add the "relative efficiency" metric to Module F, with unit tests, and rerun once the development runs of M0 and M1 of P1 (50 each). (3) Precision estimates of Module E (simulated outcomes; new $\gamma$; r = 5, 10 and 15 computed together; 200 per cohort) and choice of r by the rule of §2.3 of draft 2. (4) Precision diagnostics of D3/D4 using exposure data only. This batch uses no real outcomes (no permuted dry runs) and sets no tag | Design calculations before registration of protocol v2 | No (after the U results were known; no real outcomes involved) |
| 2026-10-12 | [U11 item 1: only modification times updated or checking scripts rerun, not involving the analysis] So that V12b and V12d of 99_verify again meet their timing conditions after manuscript.md was synchronised: (1) R15_figure_check.R rerun (32/32 PASS; only the line with the time of generation changed in the report; new MD5 recorded; the rewritten R15_figure_check_numbers.csv is identical to the baseline); (2) the modification time of supplement.docx (and manuscript.docx) updated, with the same MD5 before and after and the content unchanged; (3) R15_docx_check.R rerun (30/30 PASS; only the line with the time of generation changed; new MD5 recorded). The text of both docx files had been checked by U10 against temporary docx files generated from the current md and was identical | The user adopted approach 1 of item 1 of the U10 pending-decision file | No |
| 20 | [U11 item 3: investigation of exit code | Investigation | No |

| Date | Content | Reason | Before results were seen? |
| --- | --- | --- | --- |
| 26-10-12 | 127 (run environment, not involving the analysis)] (1) **Not "Rscript not found"**: all run wrappers use the full path of Rscript.exe (U9b_run.sh, line 5), and the file exists; the 4 runs that ended with 127 (U10 Module E simulation, 12:08, 12:52, 13:01, 13:05) all exited after the process had been running for 215–1135 seconds and had printed progress. For comparison: starting with a wrong path makes bash return 127 immediately with "No such file or directory". (2) Windows event log: there is no application crash record of any R process for these exits (the only APPCRASH that day was asus_framework.exe). Around 12:21 that day the system restarted after a blue screen (bugcheck 0xD1, DRIVER_IRQL_NOT_LESS_OR_EQUAL; the subsequent error report gave the fault location as AV_sysdiag, and sysdiag is usually the driver of the Huorong security software), which caused the session interruption in U10. (3) Conclusion: 127 does not mean that the command was not found; more likely the R process was terminated abnormally from outside (for example by security-software intervention or system instability), and Git Bash shows only the low 8 bits of the Windows exit code, so the true cause cannot be determined. (4) Handling: new U11_run.ps1, likewise using the full path, up to 3 attempts 30 seconds apart, but recording the full 32-bit Windows exit code; long runs after this batch use it. Long runs keep resuming from checkpoints (each simulation saved separately, written atomically). It is also suggested that the user check the logs of the Huorong security software or add R and the project folder to its trusted zone (written to the U11 pending-decision file) | requested by the user | |
| 2026-10-12 | [U11 items 4 and 5: covariate effects $\gamma$ in the simulations and relative efficiency (design-stage code before registration of protocol v2, using exposure data or simulated outcomes only)] (1) $\gamma$ defined centrally in U11_gamma.R according to §3.2 of draft 2 of the protocol (values fixed in advance by the user): age per 10 years OR 1.15; ASA 3 vs 1–2 OR 1.5, ASA 4–5 vs 1–2 OR 2.5; open vs | Requested by the user (U11 items 4 and 5) | No (after the v1.1 results were known; simulated outcomes only, no real outcomes involved) |

| Date | Content | Reason | Before results were seen? |
| --- | --- | --- | --- |
| | laparoscopic/robotic OR 1.5 (in the code mis = 1 means laparoscopic/robotic, so the mis coefficient is −log 1.5); log case duration per unit OR 2.0; procedure group, sex and specialty 0. Module E (U11_moduleE.R) and Module F (U11_T5_dev.R) both take values only through gamma_for(); a covariate column without a defined γ raises an error. γ = 0 is kept as a sensitivity option (zero = TRUE) and not run in this batch. This replaces the interim γ = 0 of U10 (item 2 of the U10 pending-decision file); the γ = 0 result files of U10 are kept unchanged. (2) Relative efficiency (§3.5) added to Module F: new spline_contrasts() and rel_efficiency() in U10_T5_lib.R, and an n_expo argument in fitw() (default 1; existing calls unchanged). (3) The new version of Module E saved separately as U11_moduleE.R (U10_moduleE.R kept unchanged): r = 5, 10 and 15 computed in the same fit, with the CI width of each version's own spline contrast output. Model, knots, covariates, seeds, bootstrap procedure and failure rules all unchanged. (4) Unit tests tests/test_U11_gamma_releff.R 11/11 | | |
| 2026-10-12 | [U11 item 6: precision estimates of Module E and choice of the reference point r (design-stage calculations before registration of protocol v2, simulated outcomes only)] (1) Run: U11_moduleE.R (γ the values of §3.2 of draft 2 of the protocol; r = 5, 10 and 15 in the same fit; c = 30 and 60; all versions; 200 bootstrap resamples each time; seeds as in U10). MOVER completed 200 / 200; **VitalDB completed only 4 / 200**: the R process crashed 3 times, the full exit code recorded by U11_run.ps1 was 0xC000008F (floating-point "inexact result" exception), and the Windows application log has the corresponding APPCRASH (faulting module R.dll or stats.dll). The code was not changed; by the retry rule the run stopped and only the completed part was summarised (U11E_AGG_ONLY=1). (2) By the rule of §2.3 of draft 2 (smallest mean expected CI width of E1 for D3, c = 60, over the two cohorts), **r = 15 minutes is chosen**: mean widths for r = 5 / 10 / 15 are 0.468 / | Draft 2 of the protocol, §2.3, specifies that r is chosen by simulated precision | No (after the v1.1 results were known; simulated outcomes only, no real outcomes involved; before any real-outcome run of Module E) |

| Date | Content | Reason | Before results were seen? |
| --- | --- | --- | --- |
| | 0.366 / 0.288 (MOVER 0.648 / 0.504 / 0.384, 200 simulations; VitalDB 0.288 / 0.228 / 0.191, only 4). MOVER alone already separates the three values of r in the same order (differences between adjacent r ≥ 0.12, MCSE ≤ 0.008); the differences between the three widths in the 4 VitalDB simulations (≥ 0.037) are also much larger than their MCSE (≤ 0.016). The choice is therefore unlikely to change when VitalDB is completed, but by the rules it should be confirmed after completing 200 simulations (U11 pending-decision file). r = 15 is the upper end of the candidate range. (3) Simulated outcomes only; r was chosen before any real-outcome run of Module E | | |
| 2026-10-12 | [U11 item 7: diagnostics using exposure data only] U11_D3_diagnostic.R. Two fixes to newly written code: (1) the first run was stopped by the script's own assertion (the denominator wrongly used everyone with complete covariates in the analysis data instead of first restricting to the Module A population); changed to take the Module A population first and then select those with complete covariates, asserting 320 / 738 patients; all 3 automatic reruns by the run wrapper hit the same error. (2) In the output of the 1st successful run, the reference row of A-VitalDB had only one cell <11 ("0 minutes"), which could be back-calculated by subtracting the other cells from the total, or by subtracting the number in "(0, 5]" from the "≤ 5 minutes 202 patients" already published by U10. Changed to complementary suppression: when only one cell in a row is suppressed, the adjacent interval is suppressed too. That version of the output existed only in output_safe/ on this machine, was not committed or sent to anyone, and has been overwritten by the corrected version | Bug in newly written code; small-cell protection | No (exposure data only) |
| 2026-10-12 | [Preparation before registration of draft 3 of protocol v2: covariate diagnostics, composition tables and measurement error use covariate and blood-pressure data only; the code of Modules H and I runs only on permuted or simulated outcomes] (U12, recorded before running). Also recorded, the author's answers (U11 open | Draft 3 of protocol v2 | No (after the v1.1 results were known; no real outcomes involved) |

| Date | Content | Reason | Before results were seen? |
|---|---|---|---|
| | items): (1) r = 15 minutes: confirmed by the author, to be confirmed finally after VitalDB is completed; (2) D3 and D4 in Module E expected to be "undeterminable": accepted by the author; Module E is descriptive only, and the rule of §2.4 is unchanged; (3) correlations among the mechanism components differ from expectation: confirmed by the author, written into §0.4 and §3.2 of draft 3 of the protocol (notes on M5–M7, upper limit of β); (4) the primary efficiency metric of Module F becomes $RE\_v = (\psi\_v/SE\_v)^2 \div (\psi\_ref/SE\_ref)^2$ (§3.5 of draft 3 of the protocol), with the former ratio of SEs as an auxiliary metric; (5) the grid of E3 becomes 0–60 minutes (each curve relative to its value at r, §2.3 of draft 3) | | |
| 2026-10-12 | [U12 item 2: completion run of the VitalDB Module E simulation (simulated outcomes only)] After the user dealt with the run environment (Huorong trusted zone, memory diagnostics, exiting the ASUS management software), all 11 test scripts passed at the 1st attempt; U11_moduleE.R was then resumed from its checkpoint in the background. The R process again crashed 3 times, each with the full exit code 0xC000008F (15:22, 15:31, 15:36; after running for 376, 466 and 276 seconds respectively), and, as the user required, it was neither retried further nor worked around. VitalDB completed 102 / 200 (previously 4 / 200), MOVER 200 / 200. After summarising the completed part (U11E_AGG_ONLY=1), the rule of §2.3 still selects **r = 15**: mean expected widths of E1 for D3, c = 60, over the two cohorts for r = 5 / 10 / 15 are 0.446 / 0.351 / 0.274 (VitalDB 0.244 / 0.197 / 0.164, 102 simulations). r = 15: confirmed by the author, to be confirmed finally after VitalDB is completed (U12 pending-decision file) | Completion requested by the user; crashes handled as the user specified | No (after the v1.1 results were known; simulated outcomes only) |
| 2026-10-12 | [U12 code changes and fixes to newly written code (before registration; covariates, blood-pressure data, permuted or simulated outcomes only)] (1) U11_gamma.R: gamma_for() adds the column-name mapping female → 0 (§3.2, "sex has no effect"; previously only the | Draft 3 of the protocol; bugs in newly written code; small-cell protection | No (after the v1.1 results were known; no real outcomes involved) |

| Date | Content | Reason | Before results were seen? |
|---|---|---|---|
| | prefix sex was recognised) and an extra_zero argument: the caller must declare explicitly the columns not listed in §3.2 that take 0 in that simulation (in the code checks of Modules H and I, the comorbidities "^dx_"); by default undefined columns still raise an error; the values of $\gamma$ are unchanged. (2) U10_T5_lib.R: new spline_truth() and rel_eff_wald() (RE_v, §3.5). (3) U11_moduleE.R: the E3 grid becomes 0–60 minutes, each curve relative to its value at r (§2.3); a permuted dry-run mode (output U12_moduleE_dryrun.md) and U11E_LIB_ONLY (for tests) added; results already saved in simulation mode are unaffected (E3 is not in the simulation summary). (4) Fixes to newly written code: the independent recomputation assertion for H6 in U12_lib.R first stopped on 1 case (<11) in A-VitalDB whose episode length is exactly 3 minutes, a floating-point boundary case that the two summation orders put on different sides of the threshold; changed to check against the bounds threshold ± 1e-9; the explanatory text first output by U12_composition_measurement.R gave subgroup sizes (from which <11 cells could be back-calculated), and the misclassification proportion of pancreatic surgery in A-VitalDB could be back-calculated by subtraction from the total; both changed to give no subgroup sizes and to use complementary suppression; the faulty versions existed only on this machine and were overwritten, not committed | | |
| 2026-10-12 | [Preparation before registration of draft 4 of protocol v2, using covariates, blood-pressure data, permuted or simulated outcomes only] (U13, recorded before running). The author's answers to the U12 open items: (1) the VitalDB Module E simulation is run in chunks (each R process runs one chunk; the chunk size is fixed by timing, written into this file and not changed afterwards), with a reproducibility check before completion; (2) the primary efficiency metric of Module F becomes $RE\_lin = (\theta\_v/SE\_v)^2 \div (\theta\_ref/SE\_ref)^2$ (true value and empirical SE of the log OR per 10 | Draft 4 of protocol v2 | No (after the v1.1 results were known; no real outcomes involved) |

| Date | Content | Reason | Before results were seen? |
| --- | --- | --- | --- |
| | minutes in the linear working model), with the RE and the ratio of SEs of the spline contrast as secondary metrics (§3.5 of draft 4); (3) confirmed by the author: the MOVER hepatobiliary group in Module I keeps only a main effect, without an interaction term (df of the interaction test: MOVER 3, VitalDB 2); (4) confirmed by the author: groups with fewer than 50 cases in the secondary populations are excluded as a whole; (5) confirmed by the author: when the IQR of H7 is 0, it is expressed per 10 minutes and flagged; (6) confirmed by the author: $\gamma$ for comorbidities is 0 (added to §3.2 of draft 4); (7) confirmed by the author: §2.6 corrected, and two sensitivity models, without log case duration and without ASA, added in advance whatever the diagnostics show; (8) confirmed by the author: the composition table corrected to 648 / 547 / 131. (9) The code for the formal trial runs of Module F changed to run in chunks, each replicate using its own L'Ecuyer-CMRG random-number stream (§3.6 of draft 4) | | |
| 2026-10-12 | [U13 item 1: chunk size (fixed after timing and not changed afterwards)] 1 VitalDB simulation run alone (number 103, written to a separate directory U13E_timing, deleted after timing): computation 11.5 seconds (including population construction), the whole R process 16 seconds. Under "on average no more than 3 minutes per process", **12 simulations per chunk** (expected about $12 \times 11.5 + 5 \approx 143$ seconds per chunk; with a margin, because a single simulation can slow to about 25 seconds while other R processes run). Chunks are run with U13_chunk_run.ps1 (a new R process per chunk, up to 3 attempts per chunk, completed chunks not rerun). U11_moduleE.R adds a chunk mode (U11E_CHUNK=1); the seed of each simulation depends only on its number, not on the chunking | Chunked running requested by the user | No (simulated outcomes only) |
| 2026-10- | [U13 item 1: completion of the VitalDB Module E simulation and final confirmation of r (simulated outcomes only)] Reproducibility check: VitalDB simulations 1–10 rerun in a new process | Completion requested by the user | No (after the v1.1 results were known; simulated outcomes |

| Date | Content | Reason | Before results were seen? |
|---|---|---|---|
| 12 | (separate directory) were digit-for-digit identical to the saved results (10 / 10 identical, maximum difference 0). Simulations 103–200 completed in chunks (12 per chunk, 9 chunks): 129–150 seconds per chunk; one chunk (127–138) hit a transient error of this machine at start-up (exit code 1, "locked binding", 3 seconds) and passed at the 2nd attempt; the last chunk (199–200) crashed at the 1st attempt (0xC000008F, 33 seconds) and passed at the 2nd. VitalDB 200 / 200, MOVER 200 / 200. By the rule of §2.3, **r = 15 finally confirmed**: mean expected widths of E1 for D3, c = 60, over the two cohorts for r = 5 / 10 / 15 are 0.446 / 0.351 / 0.275 (MOVER 0.648 / 0.504 / 0.384; VitalDB 0.245 / 0.197 / 0.165), before any real-outcome run of Module E | | only) |
| 2026-10-12 | [Run records of U13 items 2–12 and fixes to newly written code (before registration; simulated outcomes, permuted outcomes or synthetic data only)] (1) Development run of RE_lin (P1 M1, 50 replicates): D1 1.006, D2 1.003, D3 0.962 (MCSE 0.044), D4 0.961. (2) Module I: without the hepatobiliary interaction term, fits failed in 1 of 50 MOVER R0 simulations (6 before the change); the first run failed to parse because a column name I had added contained full-width brackets without backticks (6 attempts over two calls); passed after the fix. (3) Permuted dry run of U13_sensitivity.R: all fits succeeded in both cohorts × three models. (4) The two failures of F3 in tests/test_U13.R were problems in how the test was written (first it compared data.tables carrying a memory-pointer attribute; then the replicate numbers passed in were doubles, whereas they are integers in chunked runs), with numerical differences of 0; changed to compare after serialisation and to use integer numbers; 11/11 passed. (5) All 13 test scripts: test_U12 passed at the 3rd attempt and test_U10_T5 at the 2nd; in two diagnostic reruns of test_U12, once the child process of G5 produced no result (NO_RESULT; the child R process exited abnormally at start-up) and once 31/31, judged a transient problem of this machine; the failure of test_U10_T5 was an error at | Requested by the user; bugs in newly written code and tests | No (no real outcomes involved) |

| Date | Content | Reason | Before results were seen? |
| --- | --- | --- | --- |
| | renv start-up. U11_run.ps1 now saves stdout on failure too. (6) The scenario table of Module F (numbers of the 64 scenarios) and the truth seed (base seed + 1,000,000) were drafted by me according to §3.2 and §3.6 of the protocol, written in the header of U13_T5_run.R, awaiting the author's confirmation (U13 pending-decision file) | | |
| 2026-10-12 | [Preparation before the freeze of draft 5 of protocol v2, using covariates, blood-pressure data, permuted or simulated outcomes only] (U14, recorded before running). protocol/U10_protocol_v2_draft.md is now draft 6 (18:10, self-review revision of draft 5; draft 5 saved separately as _r5 and draft 4 as _r4), and this batch follows it. The author's answers to the U13 open items (confirmed by the author): (1) the scenario table of Module F as drafted, written into the appendix table of §3.6 of draft 5; OR 1.25 used for M1 and M5 in all 6 populations (12 scenarios); truth seed = base seed + 1,000,000, β calibration seed = 20261012; (2) P3, P3s, P4 and P4s implemented in this batch; (3) each script of the real-outcome analyses is run once in each of two independent R processes and adopted only if the two are identical (§6); (4) §3.5 now states that RE_lin evaluates the estimate averaged over starts, and a secondary metric "RE_lin by start" is added; (5) r = 15 finally confirmed, with the final numbers entered in §0.4 and §2.3 | Drafts 5 / 6 of protocol v2 | No (after the v1.1 results were known; no real outcomes involved) |
| 2026-10-12 | [U14 item 6: covariates of P3 and P4 (covariates only, by the rule of protocol §3.2)] The populations are the patients in the T8a whole database for whom the exposure can be computed in all versions at all starts: P3 8,292, P4 3,325. Missing covariates: P3 age 0, sex 0, ASA 13 cases (0.16%), log duration 0; P4 age 0, sex 0, ASA 78 cases (2.35%), log duration 0. No covariate has missingness > 5%, so all four are used, with complete-case handling: **P3 final 8,279 patients, P4 final 3,247 patients**. Written into the constants P34_USE and P34_NFINAL of U14_T5_lib.R; load_P34() recomputes by the rule at every load and stops if the | Protocol §3.2 | No (covariates only) |

| Date | Content | Reason | Before results were seen? |
| --- | --- | --- | --- |
| | result differs from the record. Sex is read separately (SEX in MOVER patient_information, deduplicated by LOG_ID keeping the first row; sex in VitalDB clinical_data), as the T8a cohort tables have no sex | | |
| 2026-10-12 | [U14 item 8: smoke test of Module F (only to confirm that the code runs)] 300 patients drawn at random from each of P3 and P4 (seed 20261999), mechanism M1 (settings of scenario 18 = P3–M1 and 34 = P4–M1), β calibration as usual (100 stacked copies), truth from only 5 stacked copies, 2 replicates; results written to a separate directory (U14F_smoke); only whether the run completes and the time of each step are reported; numerical results are not viewed or written into the report, and are deleted after the run. Not a formal scenario, nor a formal timing trial (the timing trial is done after the freeze, as in the protocol) | Requested by the user | No (simulated outcomes only) |
| 2026-10-12 | [U14 items 7–8: fitting rule on stacked data, failed evaluations not cached, smoke-test results (before the code freeze; simulated outcomes only)] (1) In the first run of the smoke test, β calibration failed at the first step: at the upper limit of β (OR 3 per 10 minutes), the simulated probabilities of a few long-exposure patients in the stacked data are close to 0 or 1, and glm.fit gives the warning "fitted probabilities numerically 0 or 1 occurred" (converged, finite coefficients), whereas the carried-over v1.1 rule counts any warning as a failure. Diagnosis (convergence and warnings only): it is triggered in the whole P3 population and in the smoke subset, but not in P1. Handling: only for the large-sample computations on stacked data (β calibration and truth), fits that have "converged, with a value for the exposure coefficient, and the only warning being fitted probabilities close to 0 or 1" are accepted (U14_T5_lib.R::fitw_stack); the analysis of each replicate still uses the v1.1 rule, unchanged; the calibration results of P1 are unaffected (unit test). Awaiting the author's confirmation (U14 pending-decision file). (2) The evaluation that failed first was written into the | | |

| Date | Content | Reason | Before results were seen? |
|---|---|---|---|
| | calibration cache, so reruns still failed; changed so that failed evaluations are not cached and failed truth steps are not treated as completed. The command deleting the smoke-test directory was refused by the permission system and not worked around; the run was repeated under a new directory name (U14F_smoke2), and the old directory (U14F_smoke) is kept for the user to handle. (3) The smoke test (300 patients each from P3 and P4, M1, truth from 5 copies, 2 replicates) ran through completely, 58 preparation steps each, with no model failure; only whether it ran and the timings are recorded. (4) Reproducibility: steps 1–2 of scenario 18 redone in a new process; the 33 cached evaluations of the β calibration and the linear truth were digit-for-digit identical | | |
| 2026-10-12 | [U14 item 10: why the double run of Module E (permuted outcomes) was judged inconsistent, and correction of the comparison rule (no real outcomes involved)] First double run (E_perm_U14): the full-precision results (.rds saved separately by u14_save) were identical in both runs (maximum difference 0); in the report .md only one line differed: "runtime-error retries: 4002 calls, 1 retry / 0 retries", i.e. in the 1st run one runtime error was redone by the in-process retry mechanism (retry_call) and in the 2nd none. By the rule this was judged inconsistent, stopped and not merged. This line is a run diagnostic (number of in-process retries), of the same kind as "time of generation" and "run time", not an analysis result; the comparison script now leaves it out, as it does those two kinds of line (U14_compare_runs.R). After the correction the double run of Module E was redone completely under a new name (E_perm_U14b), without manually merging the results of the first. In the real-outcome analyses such lines are likewise only run records | Implementation detail of the comparison rule | No (permuted outcomes only) |
| 2026-10 | [U14: stability check added to fits on stacked data (before the code freeze; simulated or synthetic data only)] Test E2 in tests/test_U14.R found that on | Loophole in newly written code (found by a test) | No (no real outcomes involved) |

| Date | Content | Reason | Before results were seen? |
| --- | --- | --- | --- |
| -12 | completely separated synthetic data glm.fit reports "converged" with no warning at all (coefficient about 26.6), and both fitw_stack and the original v1.1 rule (fitw) would accept it. Handling: fitw_stack (used only for β calibration and stacked truth) always refits once from the current estimate with a stricter convergence criterion (epsilon 1e-14, maxit 200), and a relative change of the exposure coefficient > 1e-6 counts as a failure (under separation the coefficient keeps increasing; in the example 26.6 → 31.6). The analysis of each replicate still uses the v1.1 rule (fitw), unchanged; this was written to the U14 pending-decision file for confirmation. The resumable calibration and calibrate_beta of P1 are still digit-for-digit identical (C1), and the resumable truth and truth_stack too (D1). The smoke test and the reproducibility check of the preparation steps were redone with the new code (U14F_smoke3, U14F_smoke3_repro): both P3 and P4 ran through, and the redone steps were digit-for-digit identical | | |
| 2026-10-12 | [U14 items 12–13: freeze list, tests and 99_verify] Freeze list of 41 files (output_safe/U14_freeze_manifest.md). All 14 test scripts passed: test_U14 13/13, test_U13 11/11, test_U12 31/31 (2nd attempt; at the 1st attempt the child R process of G10 produced no result, a transient problem of this machine, with the stdout of the failure saved), the other 11 at the 1st attempt. The 1st run of 99_verify exited midway (Execution halted, no result given); the 2nd gave 42/42 | Run record | No |
| 2026-10-12 | [Preparation before the freeze of draft 7 of protocol v2, using permuted or simulated outcomes only] (U15, recorded before running). protocol/U10_protocol_v2_draft.md is now draft 7 (draft 6 saved separately as _r6). The author's answers to the U14 open items (confirmed by the author): (1) the real-outcome branch of Module E implemented in this batch; (2) the fitting rule and stability check for stacked data are accepted, with a wider scope: on stacked data (β calibration, truth) only | Draft 7 of protocol v2 | No (after the v1.1 results were known; no real outcomes involved) |

| Date | Content | Reason | Before results were seen? |
|---|---|---|---|
| | results that have "converged, with a finite exposure coefficient, and the only warning being fitted probabilities close to 0 or 1" and that pass the stability check are accepted, otherwise the scenario is reported as "not calibrated"; the stability check is extended to all new analyses of v2 (each simulated replicate, Modules E, H and I, the sensitivity models, including every bootstrap refit): on top of the v1.1 rule, the model is refitted once from the converged values with a stricter convergence criterion, a relative change of the exposure coefficient > 1e-6 counts as a failure, and failures due only to this check are counted and reported separately; the completed v1.1 analyses are not changed (§2.5 and §3.7 of draft 7); (3) the smoke-test directories are deleted by the author, who confirms before the formal runs that there is no U14F_truth under derived_local; (4) the comparison of double runs excludes run-diagnostic lines (§6 of draft 7); (5) the protocol follows draft 7 | | |
| 2026-10-12 | [U15 items 6–12: real-outcome branch of Module E, heterogeneity judgement of Module I, stability check (before the code freeze; permuted or simulated outcomes only)] (1) The stability check is centralised in U15_stability.R (stab_ok: refit from the converged values with epsilon 1e-14 and maxit 200; a relative change of the exposure coefficient $\lvert\Delta b\rvert / \max(1, \lvert b\rvert) > 1e-6$ counts as a failure; failures are counted and attributed to "the v1.1 rule" or "the stability check only"), and is called from fit1 (Module E), fit_glm (Modules H and I, §2.6), fitw (each replicate of Module F) and fitw_stack (stacked data). (2) Complete analysis of Module E (U15_moduleE_full.R): E1–E5, the E3 figure and data table, the knot sensitivity analysis, the classification of §2.4, the support rule and failure counts; U11_moduleE.R no longer refuses real mode, so permuted and real runs share the same code; the bootstrap runs in chunks (200 per chunk; the indices are generated once from seed 20261009, independent of the chunking), and the report is produced after summarising; timing: one complete | Draft 7 of protocol v2; fixes to newly written code and tests | No (no real outcomes involved) |

| Date | Content | Reason | Before results were seen? |
| --- | --- | --- | --- |
| | estimation takes about 0.2 seconds; run plan U15_moduleE_plan.ps1; U14_double_run.ps1 gains -Plan; U13_chunk_run.ps1 does not retry when the outcome guard blocks the run (exit code 4); the comparison script supports PNG (byte by byte). (3) The "95% CI of the reference OR" in E5 is the percentile CI from the same paired bootstrap (the protocol does not specify the source; to be confirmed). (4) Knot sensitivity analysis: when the minimum value is heavily repeated, the default Hmisc algorithm (nk = 3) first excludes those values and then takes quantiles, so many 0 values do not make knots coincide (all versions and starts are estimable in A-MOVER and A-VitalDB); only when there are very few distinct values does it give a warning or an error, and both cases are judged "not estimable" (the first version handled only the warning; a unit test found that the error was not caught; fixed). (5) E4: converted from the full-precision v1.1 results, the 60-minute value of MOVER D3 is 0.971 (0.908–1.027); the 0.970 (0.908–1.024) in §0.2 and §2.4 of the protocol was obtained by raising the rounded 0.995 (0.984–1.004) to the 6th power (the first version of the unit test also copied this number as its expectation; changed to check the base of the conversion). (6) Module I: het_decision and the judgement table in the report. (7) The output file-name prefixes of Module H and §2.6 can be set (U12H_OUT, U13S_OUT), with unchanged defaults | | |
| 2026-10-12 | [U15 items 8 and 13–14: permuted double run of Module E, freeze list, tests and 99_verify] The permuted double run of Module E (E_perm_U15, plan script, chunked bootstrap) was consistent: maximum difference 0 over 24 files; the two runs took 1,591 and 1,300 seconds, with 1 chunk crashing (0xC000008F) and 1 chunk failing at start-up in between, both passing on retry; MOVER bootstrap failures 7 (0.35%; 1 due only to the stability check), VitalDB 0. Freeze list of 45 files (output_safe/U15_freeze_manifest.md). All 15 test scripts passed (test_U13 hit a renv start-up error at the 1st attempt and | Run record | No (no real outcomes involved) |

| Date | Content | Reason | Before results were seen? |
| --- | --- | --- | --- |
| | test_U12 had no output from the G2 child process at the 1st attempt; both passed at the 2nd). 99_verify 42/42 | | |
| 2026-10-12 | [Last changes before the freeze of protocol v2.0 and the timing trial, using permuted or simulated outcomes only] (U16, recorded before running). Protocol v2.0 (draft 8) replaces draft 7: protocol/U10_protocol_v2_draft.md is draft 8 (with Chinese notes), draft 7 saved separately as _r7; the English-only registration text is protocol/U4_supplementary_protocol_v2.0.md. The author's answers to the U15 open items (confirmed by the author): (1) E4 converted at full precision; §0.2 and §2.4 of the protocol changed to 0.971 (0.908–1.027), code unchanged; (2) the knot rule rewritten to describe the code (§2.2), with §0.4 stating that "in both databases the own knots of all versions at all starts are estimable"; code unchanged; report wording changed to "not estimable (the R0 knot algorithm could not give three distinct knots)"; (3) the CI of the reference OR in E5 is the percentile CI from the same 2,000-resample paired bootstrap (§2.3); code unchanged; a table note added to the report; (4) the stability check stops a few resamples: noted, rule unchanged, "failed only because of the stability check" kept as a separate column; (5) condition (ii) of Module I uses only groups meeting the reporting conditions in both cohorts (§2c.3); (6) the E3 figure labels changed to English. The code changes of parts one to four of this batch were all completed before tag u2-prereal-freeze-r1 was set | Protocol v2.0 | No (after the v1.1 results were known; no real outcomes involved) |
| 2026-10-13 | [U16 item 12: the permuted double run of Module E (E_perm_U16) was inconsistent; no tag set] A permuted double run with the final code and -Plan U15_moduleE_plan.ps1 was judged inconsistent (3 of 24 files differed); by the rule it stopped and was not merged. Diagnosis (only the success and reasons of resamples, not the estimates): the only difference is VitalDB resample 736, which succeeded in the 1st run and was recorded as "failed only because of the stability check" in the 2nd; the other | Code problem found by the double run (error handling) | No (permuted outcomes only) |

| Date | Content | Reason | Before results were seen? |
|---|---|---|---|
| | 3,999 resamples and 21 chunks were digit-for-digit identical. Recomputing that resample alone in two new processes gave a maximum relative change in the stability check of about 1e-16 (threshold 1e-6), the same both times, so it is not a borderline case. Most likely cause: U15_stability.R::stab_ok wrapped the refit in tryCatch, so a transient runtime error of this machine during the refit was swallowed and recorded as "stability check failed", without entering the retries of retry_call and without being recorded as a "runtime error". The fix (removing tryCatch so that errors go to retry_call) is code of the fit-failure rule, so by U16 item 12 the work stopped and the matter was written into the U16 pending-decision file for the author to decide; the second part (permuted double run of Module I consistent) and the changes of the third part are complete, and the fourth part (freeze, tag) is paused | | |
| 2026-10-13 | [The author's decisions on U16 open items 1–3 (confirmed by the author); before the code freeze, permuted or simulated outcomes only, without any real v2 result] (1) Item 1, option (A): remove the tryCatch of stab_ok() in U15_stability.R so that runtime errors during the refit go to the retries of retry_call (recorded as "runtime error" if all 3 attempts fail) and are no longer recorded as stability failures; the judgement rule of the stability check is unchanged; unit tests added; all tests and the permuted double runs of Modules E, H, I and §2.6 redone before the tag is set. (2) Item 2: before the tag, fix the small cells of the real report of Module I (MOVER event counts by group < 11 shown as "<11"; when the number of non-events is < 11, the number of events suppressed, with complementary suppression; the OR column of the hepatobiliary group changed to "not reported separately (no interaction term)"); the same protection added to the population event counts in the reports of Module H and §2.6. Only the report format changes, not the estimates. (3) Item 3: both groups A and B completed before the tag. A: in each replicate of | The author's answers to the open items; content already written in protocol v2.0 completed in the code | Yes (before any real v2 result and any formal simulation) |

| Date | Content | Reason | Before results were seen? |
| --- | --- | --- | --- |
| | Module F, sandwich SEs of the E1 spline contrast and of the ≥15-minute binary model (same method as for the linear model, clustered by patient); the bootstrap validation task of §3.4 (100 replicates each of P1–M1 and P1–M5, 500 paired bootstrap resamples, comparing the coverage of the log ratio averaged over starts); failures counted by version (recording the data column that failed and the reason; exclusion rule unchanged: if any version × start fails, the replicate is excluded as a whole from that method). B: all four categories of §2.4 output; MCSE of each performance metric; MCSE of the true κ (delta method, using the saved row-wise influence values) and upper bounds of the MCSE of the true ψ and spline values; prediction error of λc; summary across scenarios of false reassurance (ρ scale, κ scale, E1 at c = 60) and false alarm; the Module H report adds the "replicated" judgement and an "unstable" flag for bootstrap failures > 5% | | |
| 2026-10-13 | [Code changes for U16 open items 1–3 (before the code freeze; permuted, simulated or synthetic outcomes only)] (1) U15_stability.R: tryCatch removed from stab_ok(), so that an error in the refit is passed upwards; the count of checks is increased by 1 only after the refit completes; judgement rule unchanged. Retries by the callers: each resample and the full sample of Module E (existing retry_call), Module I and §2.6 (existing), the bootstrap of Module H (existing); new: the full-sample fit and the LR-test fits of Module H, and estimate_rho and spline_contrasts in each replicate of Module F, via retry_call, recorded as "runtime error" and reported separately if all 3 attempts fail; errors in the steps of β calibration and stacked truth are retried by the chunk runner (existing). (2) U12_lib.R adds small_cells() (<11 → "<11"; non-events <11 → "suppressed"; when only one cell in a column is suppressed, the smallest other cell is suppressed too; VitalDB unchanged) and h_replicated(); the group sizes and event counts in the Module I report and the population event counts in the reports of Module H and §2.6 now use small_cells(); the OR | The author's answers to open items 1–3 | Yes (before any real v2 result and any formal simulation) |

| Date | Content | Reason | Before results were seen? |
|---|---|---|---|
| | column of Module I groups without an interaction term changed to "not reported separately (no interaction term)". (3) Module F: estimate_rho() fits all columns and records the failed columns (FAILREC), still returning NULL as a whole if any column fails (exclusion rule unchanged); it also gives the sandwich SE of the ≥15-minute binary model (se_psi); new argument binary (only for skipping the binary model in the bootstrap validation); spline_contrasts() also gives sandwich SEs (se_lor, se_e1), with unchanged output when sandwich = FALSE; performance() outputs the four categories of §2.4 and the MCSE of each quantity (formulas of Morris et al. 2019, table 6; the model SE is still the mean of the SEs), and can group by (version, r, c); truth_step() also saves the sandwich SEs of each column for the binary and spline truths, and truth_assemble() gives the MCSE of the true κ (delta method) and upper bounds of the MCSE of the true ψ and E1 (mean of the SEs of the starts + the reference SE); U13_T5_run.R adds rep_estimates(), fail_by_version(), perf_psi(), perf_e1(), lambda_error(), cross_scenario() (false reassurance for E1 uses r = 15 and c = 60, as in Module E) and the bootstrap validation task of §3.4 (U13F_TASK=bootval, only scenarios 2 and 6; the outcomes of each replicate are the same as in the formal run, and the bootstrap indices are drawn in the replicate's own L'Ecuyer-CMRG stream right after the outcomes, n × 500; only the linear working model is fitted; percentile CIs; bootval_summary() compares the coverage of sandwich CIs and bootstrap CIs). (4) The Module H report adds the "replicated" judgement and an "unstable" flag for bootstrap failures > 5%. (5) The run commands of the freeze list add the bootstrap validation (2 replicates each of scenarios 2 and 6 in the timing trial; 100 each in the formal trial) and the cross-scenario summary | | |
| 2026-10- | [Design correction of the new U16 unit test F1 (code verification, not a research result)] test_U16 F1 first compared, with synthetic outcomes at "OR 1.5 per 10 minutes", the sandwich SEs of the ≥15- | Inappropriate test setting | Yes (no research result involved) |

| Date | Content | Reason | Before results were seen? |
| --- | --- | --- | --- |
| 13 | minute model and of E1 with the SE from 400 paired bootstrap resamples: ratios 0.70–0.88, not passed. Diagnosis: in the same setting, the ratio of the single-column sandwich SE of the already validated linear model to the bootstrap SD was also only 0.82–0.86; with a strong effect, near-separation in small samples gives the bootstrap distribution very heavy tails. Redone with the effect size of the protocol (OR 1.10, $γ$ of §3.2): ratios to the bootstrap SD $ψ$ 0.96–0.99 and E1 0.92–0.96, and to the robust SE (MAD) 0.90–1.04. F1 now uses OR 1.10, judged on the MAD ratio within 0.85–1.15, with the SD ratio listed as before. Also noted: in the same diagnosis, the ratio of the sandwich SE of the start-averaged log ratio of the linear model to the bootstrap SD was 0.78–0.90 (0.94–1.06 against the MAD), so the sandwich SE may be too small in small samples; this is exactly the question that the bootstrap coverage validation of protocol §3.4 is to answer; its result is reported in the formal trial, and the method is not changed because of this | | |
| 2026-10-13 | [U16 run-environment record] During U16, at one R start-up renv reinstalled renv 1.3.1 by itself (the same version as recorded in renv.lock); renv::status() shows consistency; other packages unchanged | Run record | No |
| 2026-10-13 | [Run plan and summary scripts of the U16 timing trial (before the code freeze, added to the freeze list)] New U16_pilot_plan.ps1 (runs, scenario by scenario, the preparation steps, 20 replicates and the timing of the bootstrap validation, one R process per chunk, via U13_chunk_run.ps1; if a step fails all 3 attempts, it is recorded in the status table and the scenario skipped), U16_pilot_repro.R (reruns a completed chunk in a new process and compares digit by digit) and U16_pilot_summary.R (summarises only run times, process times and failure counts, computing no estimate or performance metric, as in §3.7; extrapolates the total time to n_sim = 1,000, and to 500 for P3/P4, and judges it by the 48-hour rule). A trial run (scenarios | Execution tool for step 1 of the freeze list | Yes (simulated outcomes only; no estimate looked at) |

| Date | Content | Reason | Before results were seen? |
| --- | --- | --- | --- |
| | 1 and 2, 2 replicates each, plus 1 bootstrap-validation replicate in scenario 2; only run times and completion looked at) found and fixed two problems: -Scen of the plan script changed to a string (called with -File, "1,2" was turned into 12, so scenario 12 was run by mistake); the start of the process-time window in the summary script changed to exclude the boundary. The output_safe part of the trial-run directories has been deleted; derived_local\U16_plantest, derived_local\U16_plantest3 and vitaldb_local\U16_plantest2 need deleting by the user | | |
| 2026-10-13 | [U16 code freeze] Tag u2-prereal-freeze-r1 (annotation: "Code freeze before any real-outcome or test-simulation run of supplementary plan v2.0") placed on commit 945e7e7 (checked with git rev-parse). Freeze list of 51 files; MD5 recomputed after setting the tag: working tree 51/51 identical; in the tag 50/51 byte-identical, renv.lock differing only in line endings because of core.autocrlf (MD5 identical after conversion to CRLF; no difference in git diff). 99_verify 42/42. After the tag only documents were committed (U16_freeze_summary.md, the three documents of attachments 1–3, and additions to the progress record and to this file); files in the list unchanged | Protocol v2.0 §6 | Yes (before any real v2 result and any formal simulation) |
| 2026-10-13 | [U16 fifth part: chunk sizes for group 1 of the timing trial (P1, P2) (after the tag; simulated outcomes only; only run times and failure counts looked at)] Fixed from the first scenario of each population: scenario 1 (P1) took 9–10 seconds of process time per chunk of 20 preparation steps and 6–7 seconds per chunk of 5 replicates; scenario 9 (P2) 14–15 and 10–12 seconds respectively. The other P1 and P2 scenarios now run all preparation steps in one process (P1 58 steps, P2 61 steps, expected 30–45 seconds) and the 20 replicates in one process (expected 25–35 seconds), all far below 3 minutes per process, which also reduces the number of process start-ups. In the runs of scenarios 1 and 9, processes exited 4 times at start-up because of transient errors in renv's self-check (renv_dependencies_find_dir / | Protocol §3.7 (chunked running with ≤ 3 minutes per process) | Yes (no result involved) |

| Date | Content | Reason | Before results were seen? |
| --- | --- | --- | --- |
| | renv_lockfile_diff, before any analysis code was loaded), all succeeding at the 2nd attempt | | |
| 2026-10-13 | [U16 fifth part: chunk sizes for group 2 of the timing trial (P3s, P4s) and a corrupt intermediate file (after the tag; simulated outcomes only; only run times and failure counts looked at)] Step times of the first scenario: scenario 25 (P3s, truth on 200 stacked copies of the complete P3) averaged 5–6 seconds per step, at most 7.6 seconds; scenario 41 (P4s) averaged 2–3 seconds per step, at most 4 seconds; at most 29 seconds per process. Other scenarios: P3s preparation 10 steps per chunk (the first chunk, including calibration, expected ≤ 3 minutes), P4s 20 steps per chunk, replicates 20 per chunk throughout. A stacked-truth file of scenario 25 (derived_local\U14F_pilot\S25_truth_lin_D2_0.rds) could not be read after being written (ReadItem: unknown type 0; the writing process exited with code 0); summarising failed all 3 attempts, so the replicates of scenario 25 were not run; no code was changed and nothing was worked around; the user was asked to delete the file so that the run could resume (item 6 of the U16 pending-decision file) | Protocol §3.7 | Yes (no result involved) |
| 2026-10-13 | [U16 fifth part: anomalies in the runs of group 2 (after the tag; simulated outcomes only; only run times and failure counts looked at)] (1) Read-only check of all 2,003 stacked-truth files: 6 could not be read (1 each in scenarios 25, 26, 27, 29, 30 and 53), all of them 16 MB P3 linear-truth files (3% of the 190 large files), with the error "invalid or incomplete compressed data"; the 20 replicates of these 6 scenarios were not run because summarising the truth failed (all 3 attempts). (2) The R process for preparation steps 31–40 of scenario 54 idled for 5 hours from 12:49 (CPU at full load, working set 3 MB) and was ended manually at 17:54; the chunk runner recorded this as the 1st failure and retried. (3) From then on an external watchdog (not part of the project code) ran in the session, ending U13_T5_run.R processes running longer than 30 minutes and | Run environment of this machine | Yes (no result involved) |

| Date | Content | Reason | Before results were seen? |
| --- | --- | --- | --- |
| | recording them in output_safe/U9_tables/U16_pilot_watchdog.tsv. No frozen file was changed; the user was asked to delete the corrupt files; the assessment of hardware reliability and optional measures are in item 7 of the U16 pending-decision file | | |
| 2026-10-13 | [U16 fifth part: deleting the corrupt files at the user's request and resuming (after the tag; simulated outcomes only)] The user asked me to do the deletion: after checking paths, sizes and write times, I deleted the 6 unreadable stacked-truth files (the lin files of S25/S26/S27/S29/S30/S53, about 15 MB each) and the 3 trial-run directories (derived_local\U16_plantest, derived_local\U16_plantest3, vitaldb_local\U16_plantest2), and deleted the corresponding 6 step markers (S25_step_006, S26_step_013, S27_step_016, S29_step_017, S30_step_013, S53_step_015). When the previous session ended, the background trial had stopped in the preparation steps of scenario 43 (18:06); scenario 54 succeeded on retry after the hung process was ended, and scenario 42 was complete. The resumed run now uses an independent process outside the session (not stopped when the session ends): the 6 scenarios rerun → the remaining P4s of group 2 (43–48, 57, 58) → the first scenarios of group 3, 17 and 33 (3 replicates per chunk, to fix the chunk size); the watchdog likewise runs independently. No frozen file was changed | Requested by the user; protocol §3.7 | Yes (no result involved) |
| 2026-10-14 | [U16 fifth part: end of the timing trial (after the tag; simulated outcomes only; only run times and failure counts looked at)] User's instruction (10-13 21:4x): run to the end of the 64 scenarios, change no file and start no new R job in the meantime, and handle and record corrupt files and hangs as on that day. Followed: no project file was changed and no other R job was started in the meantime; the chunk sizes of the remaining scenarios of group 3 were set by a continuation script outside the session, using a rule fixed in advance (the average process time of the | Protocol §3.7; user's instruction | Yes (no result involved) |

| Date | Content | Reason | Before results were seen? |
| --- | --- | --- | --- |
| | first scenario's chunks of 3 replicates ÷ 3 is the conservative time per replicate, and chunk = floor(150 seconds ÷ time per replicate), limited to 1–20): scenario 17 (P3) averaged 13.4 seconds → 20 per chunk; scenario 33 (P4) 7.1 seconds → 20 per chunk; preparation per chunk P3 10 steps, P4 20 steps. Results: preparation completed for all 64 scenarios (none uncalibrated); 59 scenarios completed 20 replicates; fit failures 0 (v1.1 0, stability only 0, runtime errors 0); no hang in the runs of group 3. Another 7 of the 16 MB P3 linear-truth files were written corrupt (13/380 in total), so the replicates of scenarios 18, 19, 20, 55 and 56 were not run, awaiting deletion by the user and a rerun (pending-decision item 6). After the trial (not concurrently with it): read-only check of the truth files; P3 reproducibility check (replicates 1–20 of scenario 21, rerun in a new process, digit-for-digit identical; run at the 2nd attempt after a transient R start-up error); summary by U16_pilot_summary.R. The extrapolation of that script is distorted for failed and rerun scenarios (it counts failed attempts, including hang time, as replicate time), so a manual note and a corrected extrapolation are added at the end of the summary file (rules given in that section): all at n_sim = 1,000 take 26.9 hours ≤ 48 hours → by §3.7, n_sim = 1,000 for all scenarios (provisional, to be confirmed after the 5 scenarios are rerun). Also noted: the group numbers 49–60 in the instruction do not match the populations of the protocol's appendix table (53–54 are P3, 55–56 P3s, 57–58 P4, 59–60 P4s); the runs followed the numbers of the instruction, with the same chunk sizes, so timing is unaffected | | |
| 2026-10-14 | [U16 fifth part: timing trial fully completed (after the tag; simulated outcomes only; only run times and failure counts looked at)] At the user's request I checked and deleted the second batch of 7 corrupt stacked-truth files and their step markers, and reran scenarios 18, 19, 20, 55 and 56; during the rerun S19_truth_lin_D3_2.rds of scenario 19 was written corrupt again (the same file as the first time), was likewise deleted and | Protocol §3.7; requested by the user | Yes (no result involved) |

| Date | Content | Reason | Before results were seen? |
|---|---|---|---|
| | rerun, and succeeded at the third attempt. All 64 scenarios completed preparation and 20 replicates; fit failures 0 (v1.1 0, stability only 0, runtime errors 0); no uncalibrated scenario. Corrupt files 14 times in total (13 files), all P3 linear-truth files of about 15 MB, 8 times in the D3 column (D3_2 4 times), so the distribution is uneven (addition to pending-decision item 7). Extrapolation: the summary script (frozen code) extrapolates mechanically to 54.6 hours > 48 hours (with failed attempts multiplied by 50 and one 5-hour hang included); the corrected extrapolation is 26.9 hours ≤ 48 hours (rules in section 5.1 of U16_pilot_summary.md). The judgement under §3.7 awaits the author's confirmation (pending-decision item 8), with the recommendation n_sim = 1,000 for all. No frozen file changed | | |
| 2026-10-14 | [U16c: integrity-protection changes after the tag and before the formal trial, simulated or synthetic data only] (recorded before running) This batch takes place after tag u2-prereal-freeze-r1 (945e7e7) and before the formal trial: only I/O and process control change (read-back after writing, process timeout, per-scenario spot check), plus one report-only count of extreme values; no estimate, simulation or summary changes; the code of Modules E, H, I and §2.6 is untouched; afterwards a new tag u2-prereal-freeze-r2 is set, and r1 is kept | The author's answers to U16 open items 5–8 | Yes (before any real v2 result and any formal simulation) |
| 2026-10-14 | [U16c: Windows memory diagnostic (U16 open item 7 (A))] After the timing trial and before the formal trial, the user ran the Windows Memory Diagnostic (reported by the user as extended mode), which detected no errors. Corroboration in the system log: Microsoft-Windows-MemoryDiagnostics-Results events 1101 and 1201, 2026-10-14 15:12:02, "tested the computer's memory and detected no errors"; earlier that day, at 13:39:27, one run was cancelled midway (event 1103). The log does not record the test mode. By the author's decision: no errors, so work can continue | Author's decision (U16 open item 7 (A)) | Yes |
| 2026 | [U16c: the author's decisions on U16 open items 5–8 (confirmed by the author)] (5) | The author's answers to U16 | Yes (before any real v2 |

| Date | Content | Reason | Before results were seen? |
| --- | --- | --- | --- |
| -10-14 | U16_pilot_repro.R changed as in (b): source("U9_tools.R") added after line 1, leaving no tool that works around the problem. (6) Handling of corrupt intermediate files confirmed (delete, redo the step, resume); in the formal trial every occurrence is recorded in the run record (scenario, file, time, retry number). (7) All three measures are taken: (A) memory diagnostic (see the previous row); (B) code protection: large files read back and checked immediately after writing, and a 30-minute timeout in the chunk runner; (C) for each scenario, one chunk of replicates and one truth-preparation step spot-checked by rerunning in a new process and comparing digit by digit. Addition to item 7: the corrupt files are concentrated in the D3 column (8 of 14 times, 4 times in the single column D3_2, with the same file corrupt again after rewriting and succeeding at the third attempt), which is not purely random but not a deterministic code error either; therefore, in addition to read-back after writing, objects > 5 MB are saved uncompressed (saveRDS(..., compress = FALSE)), with the read-back check as before; the logs of the real-time protection software and the sizes of the corrupt files are checked read-only, for reporting only, without changing settings. (8) The 48-hour rule of protocol §3.7: n_sim = 1,000 for all 64 scenarios. Two extrapolations: the mechanical extrapolation of the summary script (frozen code), 54.6 hours (counting one 5-hour hang and failed attempts of about 130 seconds each as time per replicate and multiplying by 50); the corrected extrapolation, 26.9 hours (the time per replicate of failed and rerun scenarios replaced by the median of clean scenarios in the same population, and the preparation time of the hung scenario by the P3 median), plus a handling cost of about 30 hours estimated from the fault rate observed in the trial, below 48 hours. Rationale: §3.7 is a feasibility rule concerning the expected computing time; failed attempts occur per incident and do not grow with n_sim; the protocol does not specify the extrapolation method; this judgement was made before any | open items 5–8 | result and any formal simulation) |

| Date | Content | Reason | Before results were seen? | | |
|---|---|---|---|---|---|
| | simulation result was seen (the trial looked only at run times and failure counts). Fallback (independent of results, set before the formal trial): if the formal trial has not finished after an actual cumulative run time of 72 hours, the remaining unstarted whole-population scenarios of P3 and P4 are reduced to 500 replicates, completed ones are left as they are, and this is stated in the report | | | | |
| 2026-10-14 | [U16c item 14: draft 9 of the protocol (final wording of the v2.0 registration text)] The user placed protocol/U10_protocol_v2_draft.md (draft 9, MD5 b6bd647e…; draft 8 saved separately as _r8, MD5 10b7af74…, identical to the original draft 8) and an updated protocol/U4_supplementary_protocol_v2.0.md (MD5 1d08ba41…). Check: the two are identical word for word from the title line "# Supplementary analysis plan, version 2.0" (line 92 of draft 9) onwards; the English text has 648 lines and no Chinese characters. All differences from draft 8 → 9 (diff): 2 places in the Chinese notes (line 79, row 8 of the decision table changed to "the senior collaborator's confirmation of protocol v2: decided … registration does not wait for his reply"; line 82, the workflow adds "send the English text to the senior collaborator at the same time", and two new notes, "addition of draft 8, 23:10" and "addition of 10-13 03:50 (draft 9)"); 4 places in the English registration text: in §2c.1 a sentence on the composition table changed to "MOVER counts below 11 are suppressed in the analysis outputs, with complementary suppression … (small-cell rule of this project, §6)"; in §2c.2 the bracket of the reporting rule changed from "MOVER data use agreement" to "small-cell rule of this project", with two sentences added (the two purposes of the rule; the hepatobiliary group "not reported separately (no interaction term)"); §6 Small cells changed to the privacy rule of this project, stating that the data use agreement itself has no small-cell clause and that whether the paper uses exact counts is decided by the author before submission and does not affect the | Before OSF registration; does not block the code freeze" to "Review of v2.0 by the clinical author | …registration does not wait for his reply…; a change he requests before a real-outcome run is registered as an amendment (v2.1)…". Note: the changes described by the author are the small-cell wording (§2c.1, §2c.2, §6) and the hepatobiliary wording; the change to row 7h of §7 is recorded in draft 9's own Chinese note "addition of draft 8, 23:10" but was not in the description of this batch's instruction, so it is listed as found. No analysis | Finalised by the author | Yes |

| Date | Content | Reason | Before results were seen? | | |
|---|---|---|---|---|---|
| | analysis; row 7h of the table in §7 changed from "Final approval of v2.0 by the clinical author | | definition changed | | |
| 2026-10-14 | [U16c second part: code changes for integrity protection (only I/O and process control; simulated or synthetic data only)] (8) New U16_io.R::safe_save(): write to a temporary file → read it back immediately → compare digit by digit with the object in memory (identical() after both pass through serialize/unserialize) → rename only if they agree; if they disagree or reading back fails, rewrite, up to 3 times; if it still fails, record "write failed" and stop() (the step does not count as complete and is retried by the chunk runner); objects > 5 MB with compress = FALSE (author's addition); every failed check recorded in output_safe/U9_tables/U16c_write_log.tsv. All 5 places in Module F that write .rds now use it: the preparation summary, the replicate chunks and the bootstrap-validation chunks in U13_T5_run.R, and the evaluation cache of β calibration and the stacked-truth steps in U14_T5_lib.R. (9) U13_chunk_run.ps1: at most 30 minutes per R process (-TimeoutSec, default 1,800); on timeout the process tree is ended with taskkill /T /F, recorded as one failed attempt ("timeout" in the run record) and retried under the original rule (≤ 3); two new arguments, -RetryWaitSec and -LogDir, only for unit tests; replaces the independent watchdog of the session. (10) New U16_repro_check.R (extended from U16_pilot_repro.R): check mode reruns in a new process the 1st chunk of replicates and the 2nd truth-preparation step of the scenario (linear truth of the reference column; for the whole populations P3 and P4, the single linear-truth step) and compares them digit by digit with the original files, exit code 0 / 3 / 2; archive mode moves the scenario's files to mismatch_<time>/ (without deleting). Integrated into U16_pilot_plan.ps1: spot check after each scenario completes (up to 3 attempts if it cannot complete); mismatch → move the files away (up to 3 attempts) → rerun the whole scenario once → spot check again; mismatch again → stop (exit code 5); new | estimate − median | > 10 × MAD, using R's mad(); NA when MAD = 0); the protocol has no such item, so it is a "report-only" addition that excludes no replicate and leaves the computation of the other metrics unchanged. (5) U16_pilot_repro.R adds source("U9_tools.R") after source("config.R") (the author chose (b); the original said "after line 1", but line 1 is a comment separator, so it was added after the first source). Two problems in newly written code were found and fixed during development: in U16_pilot_plan.ps1, $R (the Rscript path) and $r | The author's answers to U16 open items 5 and 7, and the U16c instruction | Yes (before any real v2 result and any formal simulation) |

| Date | Content | Reason | Before results were seen? |
|---|---|---|---|
| | arguments -LocalDir, -Check and -TimeoutSec; the spot-check process has the same 30-minute limit. (11) U10_T5_lib.R::performance() adds n_extreme_10mad (number of replicates with | | (the spot-check result) clashed because PowerShell variable names are case-insensitive, renamed $RSCRIPT / $rc; the "move the files away" step originally started R only once and stopped on a transient R start-up error of this machine, changed to up to 3 attempts. (12) New tests/test_U16c.R (9 items: W1–W4 read-back after writing and fault injection, T1–T2 timeout and normal chunks, R1–R2 per-scenario spot check and fault injection, X1 extreme-value count). (13) git diff u2-prereal-freeze-r1 -- U11_moduleE.R U15_module |

| Date | Content | Reason | Before results were seen? |
| --- | --- | --- | --- |
| | | | E_full.R U15_moduleE_plan.ps1 U12_moduleH.R U12_moduleI.R U13_sensitivity.R U12_lib.R U15_stability.R U10_outcome_guard.R U14_double_run.ps1 U14_compare_runs.R is empty (0 bytes): the analysis code of Modules E, H, I and §2.6, the outcome guard and the double-run comparison are unchanged, so by the author's rule the permuted double runs are not redone. Note: the chunked bootstrap of Module E runs via U13_chunk_run.ps1, to which this batch added only the process timeout (it is not in the list above), |

| Date | Content | Reason | Before results were seen? |
| --- | --- | --- | --- |
| | | | changing no computation |
| 2026-10-14 | [U16c item 16: code freeze r2] Tag u2-prereal-freeze-r2 (annotation: "Integrity protections (write verification, timeout, per-scenario reproducibility check), repro tool fix, protocol v2.0 final wording; no change to any analysis code") placed on commit 18e2013 (checked with git rev-parse; git status --porcelain was empty before the tag was set); u2-prereal-freeze-r1 (945e7e7) kept unchanged. Freeze list of 54 files (the 51 of r1 + U16_io.R, U16_repro_check.R, tests/test_U16c.R): working tree 54/54 identical to the list; in the tag 53/54 byte-identical, renv.lock differing only in line endings because of core.autocrlf (identical after conversion to CRLF, as at r1). 99_verify 42/42. All file differences r1 → r2 (git diff --stat, 35 files, 21 added, 14 modified): code and tests: U10_T5_lib.R (count of extreme values in performance()), U13_T5_run.R (safe_save), U13_chunk_run.ps1 (30-minute timeout), U14_T5_lib.R (safe_save), U15_freeze_manifest.R (list and run order), U16_io.R (new), U16_pilot_plan.ps1 (per-scenario spot check, -LocalDir, -Check, -TimeoutSec), U16_pilot_repro.R (loading order), U16_repro_check.R (new), tests/test_U16c.R (new); protocol: protocol/U10_protocol_v2_draft.md (draft 9), protocol/U10_protocol_v2_draft_r8.md (new, original text of draft 8), protocol/U4_supplementary_protocol_v2.0.md (English text of draft 9); documents and run records: deviations.md, output_safe/U15_freeze_manifest.md, U16_code_vs_protocol.md, U16_freeze_summary.md, U16_implementation_notes_v2.md, U16_manuscript_audit.md, U16_pilot_summary.md, U16_progress.md, the pending-decision files of U16 and U16c, and under output_safe/U9_tables/ U13_chunk_attempts.tsv, U14F_pilot_status.tsv, U14_double_runs.tsv, U16_pilot_driverA.txt, U16_pilot_driverB.txt, | Protocol v2.0 §6; author's instruction U16c item 16 | Yes (before any real v2 result and any formal simulation) |

| Date | Content | Reason | Before results were seen? |
|---|---|---|---|
| | U16_pilot_repro.txt, U16_pilot_watchdog.tsv, U16_tests.txt, U16b_double_status.txt, U16c_repro_check_dev.tsv, U16c_tests.txt, U16c_tests_all.txt (most of these documents were added by several document-only commits after r1: 90a43d0, 7af1b56, 5d84fe9). The analysis code (Modules E, H, I, §2.6, outcome guard, double-run comparison) has no differences | | |
| 2026-10-14 | [U16c item 17: PDFs for registration] Same procedure as for v1.1: Markdown → HTML (conversion script in the scratchpad: the version used for v1.1 with numbered lists, italics and code blocks added, style unchanged) → printed with Chrome in headless mode (--headless=new --no-pdf-header-footer, separate temporary profile directory). protocol/U4_supplementary_protocol_v2.0.pdf (English text of draft 9, title "Supplementary analysis plan v2.0") and protocol/U16_implementation_notes_v2.pdf (attachment 2, updated for r2: read-back after writing, timeout, per-scenario spot check, count of extreme values, explanation of r1 → r2, summary of the timing-trial results and the n_sim decision; title "Implementation notes for plan v2.0"). At the first generation, a bash variable was not expanded and the PDFs were written by mistake outside the project to <local folder>\mover_gi_project$p (containing only the content of these two documents, no data); deleted after checking. After tag r2 only documents were committed (the two PDFs, the implementation-notes md, deviations, pending decisions, progress and freeze summary); files in the list unchanged. MD5: U4_supplementary_protocol_v2.0.pdf = bf76fe128a2fcc90f0102db327a2f340 (549,168 bytes), U16_implementation_notes_v2.pdf = 804f8ec8542171932f23c90f41eedb6a (539,265 bytes); PDF generator Skia/PDF m155 (m154 at v1.1) | Author's instruction U16c item 17 | Yes |
| 2026- | [The author's answers to U16c open items 1–4 (confirmed by the author)] (1) The change to row 7h of §7 in the English | Confirmed by the author (U16c open items 1–4) | Yes (before any real v2 result and |

| Date | Content | Reason | Before results were seen? |
|---|---|---|---|
| 10-14 | registration text of draft 9 of the protocol ("Final approval…" → "Review of v2.0 by the clinical author…; registration does not wait for his reply…") is intentional, decided by the author on 10-12, and registered with draft 9. (2) The 30-minute timeout of the chunk runner U13_chunk_run.ps1 also applies to the chunked bootstrap of Module E: noted by the author; the permuted double run of Module E is not redone. (3) Whether to add derived_local and vitaldb_local to the Huorong trusted zone is left to the author for later; no security-software setting was changed. (4) The Status paragraph of the protocol keeps the original wording "frozen at git tag u2-prereal-freeze-r1", with no draft 10; the code used for the formal trial and the real-outcome analyses is r2 (u2-prereal-freeze-r2, 18e2013), and the explanation of r1 → r2 follows the OSF registration summary and the implementation notes (protocol/U16_implementation_notes_v2.pdf). The formal trial (step 3 of the freeze list) starts after the author has registered and given notice | | any formal simulation) |
| 2026-10-14 | [U17: registration of protocol v2.0; start of the real-outcome analyses] Protocol v2.0 was registered on OSF (https://osf.io/dujma) on 2026-10-14 at 16:58 (Taipei time, OSF "Date registered"; under embargo, with administrator approval pending); from this entry on, the real-outcome analyses are run; code = tag u2-prereal-freeze-r2 (18e2013). Addition (confirmed by the author, 2026-10-14, before running): the author clicked Approve in the OSF e-mail, and the registration changed from "Pending Approval" to effective (still under embargo). The passphrase U_REAL_OUTCOME=YES_AFTER_OSF_V2 is set only in the environment of the process running the command and is not written into any file | Author's instruction U17 items 0, 1 and 4; protocol v2.0 §6 | Yes (this entry was committed before any real v2 result) |
| 2026-10-14 | [U17: run order swapped (confirmed by the author, before running)] The order in the freeze list (output_safe/U15_freeze_manifest.md, r2) is step 3, formal trial of Module F → step 4, bootstrap validation → step 5, | Confirmed by the author (question before the U17 run) | Yes (before any real v2 result) |

| Date | Content | Reason | Before results were seen? |
| --- | --- | --- | --- |
| | real-outcome analyses after registration. By the author's decision, step 5 is done first (the double runs of Modules E, H, I and §2.6, with the same commands as step 5 of the list), and the formal trial of Module F and the bootstrap validation are moved to U18 (to be announced separately after the author's check). Rationale and consequences: protocol v2.0 §6 requires only that the code be frozen before any real-outcome run, without fixing the order of simulations and real-outcome analyses; Module F uses simulated outcomes only, and all its settings ($\gamma$, effect sizes, n_sim = 1,000, the 72-hour fallback, chunk sizes) are frozen in r2 or recorded in advance in this file, so real results cannot change them. The two items of the U17 instruction, "pause if the timing trial is still running / resume after it ends", do not apply: all 64 scenarios were completed on 2026-10-14, and no R process was running at the check before running; the commands of "step 3 of the list" mentioned in item 5 of the instruction are step 5 in the r2 list, with the same commands | | |
| 2026-10-14 | [U17: file names of the Module E report (confirmed by the author, before running)] In real mode the frozen code U11_moduleE.R writes the report as output_safe/U15_moduleE_results.md, _E3.png and _E3.csv (file names written in the code), whereas the U17 instruction asks for V2_moduleE_results.*. The code is not changed: once the double run is consistent and adopted, the three files are copied byte by byte to output_safe/V2_moduleE_results.md, V2_moduleE_results_E3.png and V2_moduleE_results_E3.csv, both sets kept, with MD5 checked before and after copying | Confirmed by the author (question before the U17 run) | Yes (before any real v2 result) |
| 2026-10-14 | [U17 items 5–6: real-outcome double runs (code = r2)] Run in turn between 17:10 and 17:20. (1) Module E (E_real, -Plan U15_moduleE_plan.ps1): both runs were blocked by the outcome guard in the 1st chunk (exit code 4, about 6 seconds each); no real outcome was read and no value or report was produced. The cause is a conflict inside the frozen code (present in | Protocol v2.0 §6; author's instruction U17 | Module E: before any Module E result; H, I, §2.6: this entry is a run record |

| Date | Content | Reason | Before results were seen? |
|---|---|---|---|
| | both r1 and r2): U13_chunk_run.ps1 clears U_REAL_OUTCOME before starting each R process (written for Module F at U13, commit d890e73), whereas U15_moduleE_plan.ps1 borrows this runner and assumes that the passphrase reaches every R process; the earlier permuted double runs needed no passphrase, so the conflict did not show. The code was not changed and nothing was worked around; the handling was written into item 1 of the U17 pending-decision file. (2) Module H (H_real): the two runs took 252 and 253 seconds, 2 files consistent (maximum difference 0); adopted output_safe/V2_moduleH_results.md. (3) Module I (I_real): 11 seconds each, 3 files consistent (maximum difference 0); adopted output_safe/V2_moduleI_results.md. (4) §2.6 sensitivity models (S_real): 8 seconds each, 2 files consistent (maximum difference 0); adopted output_safe/V2_sensitivity_results.md. Every run succeeded at the 1st attempt, without crashes. Note on how the runs were made: the wrapper U14_double_run.ps1 was called with & in the same PowerShell process rather than with powershell -File, so that the three output file names of Module E could be passed as an array (with -File they would be treated as one string); neither the script nor the arguments were changed | | |
| 2026-10-14 | [U17b: the author's answers to U17 open items 1–3 (confirmed by the author)] (1) Module E blocked by the frozen runner: option (a), changed to a whitelist: U13_chunk_run.ps1 clears U_REAL_OUTCOME by default and keeps it only when the file name of -Script is exactly U11_moduleE.R; the 11 analysis files of list item 13 are left untouched; after the fix, it is first shown with permuted outcomes that the results are digit-for-digit identical to U16b, then tag u2-postreg-fix-r1 is set, and then the real-outcome double run of Module E is made. (2) Tag u2-real-r1 is set once all four modules are complete (pointing to the commit containing the four V2_ results). (3) Failure counts of Module H: | Confirmed by the author (U17 open items 1–3) | The fix: before any real Module E result; the real results of H, I and §2.6 had already been produced |

| Date | Content | Reason | Before results were seen? |
| --- | --- | --- | --- |
| | option (a), a read-only script U17_failure_counts.R takes the three count columns from the result objects saved by the two runs. Also: the author confirmed in conversation that the U17b / U18 instructions are to be carried out in full, including starting the formal trial of Module F automatically after the fourth part is complete | | |
| 2026-10-14 | [U17b items 1–5: fix to the runner after registration (tag u2-postreg-fix-r1)] Recorded faithfully in time order: (a) at 17:10, the first real-outcome run of Module E (E_real) was blocked in the 1st chunk by the frozen chunk runner (which clears U_REAL_OUTCOME before starting each R process); no real outcome was read and no Module E value was produced. (b) The real results of Modules H, I and §2.6 had been produced at 17:10–17:22 (adopted after consistent double runs, commit c821eb2). (c) This fix came afterwards (about 17:30–18:35) and before any real result of Module E, and changes only how environment variables are passed to child processes: line 18 of U13_chunk_run.ps1 changed from unconditional clearing to "clear unless the file name of -Script is U11_moduleE.R (case-sensitive)" (two comments also changed). The estimands of Module E, the knots (1.00 / 15.00 / 73.90 and the knot sensitivity), r = 15, c = 30 / 60, the bootstrap with 2,000 resamples and seed 20261009, the margins (0.95–1.05, 0.90–1.11, ±1 percentage point), the classification rule, the support rule and the failure rule all follow the protocol registered at osf.io/dujma, unchanged; the diff of the 11 analysis files of list item 13 against r2 is 0 bytes. (d) Evidence of digit-for-digit identity with permuted outcomes: Module E was run on permuted outcomes with the fixed runner using the commands of the freeze list (E_perm_U17b, no passphrase set); the two runs agreed with each other (24 files, maximum difference 0) and were compared with the 1st run of E_perm_U16b saved at U16b: both the 1st and 2nd runs agreed on all 24 files with maximum difference 0, and the MD5 of the 22 chunk files and the summary | Protocol v2.0 §6 (changes after the freeze recorded in this file, with their timing relative to results); confirmed by the author | No: after the real results of H, I and §2.6; Yes: before any real Module E result and any formal Module F simulation |

| Date | Content | Reason | Before results were seen? |
| --- | --- | --- | --- |
| | object were identical one by one (23/23). The old report output_safe/U15_moduleE_dryrun.md overwritten by the wrapper was restored from git. (e) New tests/test_U17b.R (5 items: code check; a stand-in for U11_moduleE.R receives the passphrase; U13_T5_run.R, other script names and names differing in case are all cleared; without the passphrase or with a wrong value Module E is blocked, exit code 4; the test uses only placeholder values and no real passphrase), and the read-only script U17_failure_counts.R. All 18 test scripts rerun, 265 items in total, all passed (output_safe/U9_tables/U17b_tests_all.txt); those not passing at the first attempt: test_U13 (2 times), test_U10_T5 (2 times) and test_U9b_v8 (1 time) exited within seconds to tens of seconds without any FAIL line and passed on retry; at the 1st attempt of test_U12, the child processes under test for the two items G7 and G10 gave no output (NO_RESULT, the same transient child-process start-up error as recorded at U15), and a separate rerun passed (31/31), code unchanged. (f) Freeze list updated to 56 files (adding tests/test_U17b.R and U17_failure_counts.R); compared with the r2 list, only U13_chunk_run.ps1 changed its MD5; 99_verify 42/42 | | |
| 2026-10-14 | [U17b items 6–8: real-outcome double run of Module E (code = tag u2-postreg-fix-r1, 49afa90)] Name E_real_U17b (the blocked E_real directory of U17 is kept, and the wrapper does not allow duplicate names); command as in U17: U14_double_run.ps1 -Plan U15_moduleE_plan.ps1, called with & in the same PowerShell process, with the three output names passed as an array; the passphrase set only in the environment of the process running the command. 18:32–19:07: the two runs took 999 and 1,071 seconds, both completing at the 1st attempt; in between, 6 chunks hit transient R start-up errors (exit code 1 within 0–6 seconds) and passed when retried by the chunk runner; no crashes. Comparison consistent: 26 files, maximum difference 0. After adoption, output_safe/U15_moduleE_results.md, | Protocol v2.0 §2 and §6; confirmed by the author | This entry is a run record |

| Date | Content | Reason | Before results were seen? |
| --- | --- | --- | --- |
| | _E3.png and _E3.csv were copied byte by byte to V2_moduleE_results.md, V2_moduleE_results_E3.png and V2_moduleE_results_E3.csv (MD5 02f7d251…, ed30532a… and 51488eed… respectively, identical before and after copying; the procedure confirmed by the author). The report contains everything specified in §2.3–§2.5 of the protocol (E1 with two sets of margins, E2, the maximum difference and figure of E3, E4, E5 / not estimable, the knot sensitivity, the support rule, three failure columns, the instability judgement). MOVER failures 1 / 2,000 (due only to the stability check), VitalDB 0; the support rule is met for both c = 30 and 60; the Module E report has no MOVER count cell needing suppression. The original commit of the real results of H, I and §2.6 is c821eb2; tag u2-real-r1 points to the commit containing the four V2_ results (the commit containing this entry, whose hash is recorded in output_safe/U17b_progress.md) | | |
| 2026-10-14 | [U18 preparation: driver of the formal trial of Module F] New U18_moduleF_driver.ps1 (runs independently outside the session, as for the timing trial): it only calls the frozen U16_pilot_plan.ps1 in turn with the commands of steps 3 and 4 of the freeze list (P1, P2 → P3s → P4s → whole population P3 → whole population P4; n_sim = 1,000 per scenario; the §3.4 bootstrap validation after all 64 scenarios are complete), changing no computation. Also implemented: the 72-hour fallback (the whole-population scenarios of P3 and P4 are called one by one, and if before a scenario starts the cumulative run time, the sum of the times of the plan calls, exceeds 72 hours, that scenario is reduced to 500 replicates and this is marked in the progress table); a prerequisite check (V2_moduleE_results.md and tag u2-real-r1 must exist, otherwise the matter is written into the U18 pending-decision file and the driver stops); after each group, the number of completed scenarios, run time, failed attempts and spot-check counts are appended to output_safe/U18_progress.md (no | Author's instruction U17b, fifth part | Yes (before any formal Module F simulation) |

| Date | Content | Reason | Before results were seen? |
| --- | --- | --- | --- |
| | summarising, no performance metric looked at); when the run plan exits with code 4 or 5, a pending decision is written and the driver stops; scenarios skipped because a step failed all 3 attempts are written into the U18 pending-decision file. The counting part was tested offline with the records of the timing trial (without running R) | | |
| 2026-10-14 | [U18 in progress: handling of hung processes (requested by the author, 22:2x)] In the first 3 hours of the formal trial of Module F, R processes hung idle 2 times (continuous CPU use, empty error log): (1) scenario 9, replicates 701–720, from 20:31:51, ended as a process tree by the 30-minute limit of the chunk runner at 21:01:51, with the 2nd attempt completing in 29 seconds; (2) the per-scenario spot-check process of scenario 11 (U16_repro_check.R), from 21:59:38. The author asked for supervision every 10 minutes and for hangs to be dealt with promptly. Procedure (only doing earlier what the timeout would do, changing no code or setting): when a periodic check finds an Rscript process that has run for more than 10 minutes (normally a single process takes at most about 2.5 minutes), first confirm from the process command line that it is a Module F process, then end its process tree (taskkill /T /F), and let the runner or run plan retry it as a failure and record it. Following this procedure, the spot-check process of scenario 11 (running for 26 minutes) was ended at 22:26; the run plan recorded the 1st spot check as failed (exit code 1), and 30 seconds later the 2nd spot check completed in 44 seconds, identical digit for digit. An ended process writes no result file (all writes go through read-back after writing and then renaming), retries compute from the beginning, and each replicate has an independent random-number stream, so the results are unaffected | Requested by the author (in conversation) | Yes (process control during the run; before any Module F result was looked at) |
| 2026-10- | [U18 in progress: record of hung processes (continued)] At 23:02 the spot-check process tree of scenario 12 was ended under the 10-minute rule (its U13_T5_run.R child process rerunning | Requested by the author (in conversation) | Yes (process control during the run; before any Module |

| Date | Content | Reason | Before results were seen? |
| --- | --- | --- | --- |
| 14 | the 1st chunk of replicates had been idling since 22:51:47); the 1st spot check was recorded as failed, and the 2nd completed in 45 seconds, identical digit for digit. So far, in 4 hours of the formal trial, processes hung 3 times: 1 replicate chunk of scenario 9 (handled automatically by the 30-minute limit) and 1 spot check each in scenarios 11 and 12 (ended manually); each completed normally after retry | | F result was looked at) |
| 2026-10-15 | [U18 in progress: scenario 26 skipped because of transient R start-up errors] 04:01:51–04:02:52, the chunk of replicates 841–860 of scenario 26 was aborted 3 times in a row at R start-up by transient errors in renv's self-check (renv_dependencies_find_dir → file.info "invalid filename argument", 0 seconds each, the same start-up error as had occurred many times before); under the frozen rule (at most 3 attempts per chunk) the run plan skipped the remaining steps of this scenario and went on to scenario 27. Replicates 1–840 were complete and saved with read-back after writing; this is not a corrupt file, and no file is deleted. To avoid two runners sharing log files, nothing is rerun in parallel; after the driver has finished the remaining groups, scenario 26 is rerun alone with the command of step 3 of the freeze list (completed chunks skipped automatically), and then the bootstrap validation is done as in step 4 (the driver does not do the bootstrap validation when fewer than 64 scenarios are complete, so this step is started manually with the same command) | Requested by the author (periodic supervision, prompt repair) | Yes (handling of the run flow; before any Module F result was looked at) |
| 2026-10-15 | [U18 in progress: new .renvignore (confirmed by the author, U18 open item 1 (a))] At 2026-10-15 11:20:21 a .renvignore with only three lines, output_safe/, derived_local/ and vitaldb_local/ (no code directory), was created in the project root. At that time 43 scenarios were complete (scenario 26 awaiting a rerun, scenario 17 running); the running driver was not stopped. Reason: the project's renv setting is snapshot.type = implicit, so at the start of each R process renv scans the project | Confirmed by the author (U18 open item 1) | Yes (before any Module F result was looked at) |

| Date | Content | Reason | Before results were seen? |
| --- | --- | --- | --- |
| | directories for dependencies; this run itself keeps writing temporary files and renaming them in output_safe/U9_tables/U13F_parts (read-back after writing), and when the scan hits a file being renamed or already gone, it reports renv_dependencies_find_dir → file.info "invalid filename argument" and aborts the start-up; the more files, the more often (46 times from the start until then, including 3 in a row for one chunk of scenario 26, which was therefore skipped). The file only makes renv skip these three directories, which hold only results and data, when scanning for dependencies: renv.lock is not changed (MD5 bef6f48d33f4f902c1f103603b0aacae before and after), installed packages are not changed, and no code or computation is changed. Checks after creation: (1) MD5 of renv.lock unchanged; (2) the first R process started afterwards (scenario 17, replicates 961–980, started 11:20:55) completed normally in 60 seconds, exit code 0; (3) the first per-scenario spot check afterwards (scenario 17, 11:24:27) was identical digit for digit. .renvignore is added to the freeze list when tag u2-sim-r1 is set | | |
| 2026-10-15 | [U18 in progress: record of hung processes (continued)] At 13:08:52 the process tree of replicates 421–440 of scenario 19 was ended under the 10-minute rule (idling since 12:58:33 with continuous CPU use; normally about 1 minute per chunk); the runner recorded the 1st failure, and the 2nd attempt completed in 58 seconds. Hangs so far: 4 in total (scenario 9 replicates, scenarios 11 and 12 spot checks, scenario 19 replicates), all completing normally after retry | Requested by the author (in conversation) | Yes (process control during the run; before any Module F result was looked at) |
| 2026-10-15 | [U18 in progress: accidental interruption of the driver and resumption] At about 20:47 the console window running the driver received Ctrl+C (the chunk error log ends with "^C"; the system did not restart; the author confirmed an accidental exit), and the driver, run plan, chunk runner and R processes all exited. At that time 52 scenarios were complete; | Requested by the author (periodic supervision, prompt repair) | Yes (handling of the run flow; before any Module F result was looked at) |

| Date | Content | Reason | Before results were seen? |
|---|---|---|---|
| | replicates 1–760 of scenario 54 were saved, and the running chunk 761–780 had written no file (read-back after writing writes a temporary file first and then renames it). Handling: three resumption arguments added to the driver U18_moduleF_driver.ps1 (the defaults reproduce the original behaviour; no computation changed): -ResumeAt (skips groups 1 and 2 and the whole-population scenarios of P3 / P4 already completed, without repeating spot checks), -CumOffsetHours (cumulative run time used before the interruption, counted towards the 72-hour fallback) and -Since (start point of the anomaly counts). Restarted in a hidden window at 20:50:26: -ResumeAt 54 -CumOffsetHours 25.63 (= 24.8 hours at the end of scenario 53 + 0.83 hours of scenario 54 before the interruption) -Since "2026-10-14 19:10:56"; completed chunks skipped automatically, and scenario 54 resumed from replicate 761, normally. Scenario 26 is still rerun as planned after the remaining groups. After resumption each chunk took about 30 seconds (about 60 seconds before the interruption), which affects only run time, not results (each replicate uses an independent random-number stream) | | |
| 2026-10-15 | [Arrangements for finishing U18 (author's instruction, 22:4x)] The author asked that, after the driver finishes, there be no waiting and the following be done in turn: (i) rerun the remaining replicates of scenario 26; (ii) if the driver has not done it, do the §3.4 bootstrap validation (scenarios 2 and 6); (iii) summarise and write V2_moduleF_results.md as in U17b item 17, check against §3.8, run 99_verify, commit and set tag u2-sim-r1 (with .renvignore added to the freeze list); anything requiring deletion of files or a decision by the author is written into the U18 pending-decision file and skipped. The driver does not do the bootstrap validation when fewer than 64 scenarios are complete (only scenario 26 was incomplete), so U18_post_driver.ps1 was added (running independently outside the session, started in a hidden window at 22:49:06, PID 38072): after the driver | Author's instruction (in conversation) | Yes (before any Module F result was looked at) |

| Date | Content | Reason | Before results were seen? |
| --- | --- | --- | --- |
| | (PID 38208) exits, it first reruns scenario 26 with the commands of the freeze list (P3s, preparation 10 steps per chunk, replicates 20 per chunk, n_sim = 1,000, completed chunks skipped automatically), then does the bootstrap validation (-Scen "2,6" -BootReps 100), and writes DRIVER_DONE in U18_progress.md when both are complete; no computation changed, only the completed scenarios and files counted | | |
| 2026-10-15 | [U18 in progress: record of hung processes (continued)] At 23:20 the process tree of replicates 21–40 of scenario 57 was ended under the 10-minute rule (idling since 23:09:59 with continuous CPU use; normally about 16 seconds per chunk); the runner recorded the 1st failure and retried, completing normally. Hangs so far: 5 in total (scenario 9 replicates, scenarios 11 and 12 spot checks, scenario 19 replicates, scenario 57 replicates), all completing normally after retry | Requested by the author (in conversation) | Yes (process control during the run; before any Module F result was looked at) |
| 2026-10-16 | [U18 completed: formal trial of Module F and bootstrap validation] 64 / 64 scenarios, each with n_sim = 1,000, all complete (the 72-hour fallback was not triggered; cumulative run time 28.7 hours at the end of scenario 58); scenario 26 was completed by the finishing script U18_post_driver.ps1 at 2026-10-15 23:56; the §3.4 bootstrap validation (100 replicates each of scenarios 2 and 6) was completed at 2026-10-16 02:25. All 64 per-scenario spot checks were finally identical digit for digit; read-back checks after writing failed 0 times. Anomalies in total: 5 hangs (1 by the 30-minute limit of the runner, 4 ended manually under the 10-minute rule), 8 crashes 0xC000008F, 77 transient errors with exit code 1 (plus 2 with exit code 1 from manual termination), all normal after retry; 1 chunk skipped after 3 failures (scenario 26, rerun); 1 accidental interruption of the driver (resumed). Model failures (exclusion rule unchanged): 26–28 per version among 64,000 replicates (v1.1 rule 5–6, stability only 0, runtime errors 21–22, concentrated in P4s); β capped in 10 scenarios (8, 24, 32, 40, 48 for M7; 22, | Protocol v2.0 §3.7; author's instruction | Yes (runs completed before any Module F result was looked at) |

| Date | Content | Reason | Before results were seen? |
|---|---|---|---|
| | 30, 50, 54, 56 for M5) | | |
| 2026-10-16 | [U18 item 17: method of summarising (only frozen code called, no computation changed)] The first summary of everything in one R process (U18_moduleF_report.R) gave the internal R error of this machine "cannot change value of locked binding for 'use'" (in var()) for 9 scenarios, plus one reading warning "invalid or incomplete compressed data", so the results were not used; then all 4,251 result files were checked one by one (read completely, with reading warnings also counted as failures), and all read successfully at the first attempt, so the files are not corrupt. Changed to chunked summarising: a new R process for each scenario and for the bootstrap validation (aggregate_scen / bootval_summary, reading warnings treated as errors, results written with safe_save and read back), up to 5 failures, with the process tree ended if a chunk takes > 2 minutes; two rounds completed independently (the first round succeeded completely after 58 retries, with no outright failure), and only after all 65 summary objects were compared item by item and found identical were output_safe/V2_moduleF_results.md and U9_tables/V2_moduleF_*.csv generated from the first round. R_ENABLE_JIT=0 was also tried but did not remove the internal error and was not used for the final report. The summary scripts and the newly written fact-table script U18_moduleF_s38_facts.R (for the §3.8 check; reading only the summary objects consistent between the two rounds) change no estimate | Author's instruction (item 17) | Summarising after all runs were complete; no definition or setting changed |
| 2026-10-16 | [U18 item 17: handling of κ and RE_lin under M0 (recorded as found)] Protocol §3.3 / §3.5 specifies that κ and RE_lin are undefined under M0; the frozen code decides by whether the true θ_ref is exactly 0, and under M0 the true θ_ref is only close to 0 (random error of the stacked truth), so values were given. Sections 2 and 5 of the report show "undefined (M0)" for the M0 rows (the raw values are kept in the CSV and not interpreted). The κ-scale false reassurance | Protocol v2.0 §3.3 and §3.5 | No (found during summarising; no code or definition changed because of it) |

| Date | Content | Reason | Before results were seen? |
|---|---|---|---|
| | of cross_scenario() in the frozen code includes 3 M0 rows (P3 D4, P4 D3, P4 D4): result as computed 0.165 (25 rows, MCSE 0.002); excluding the M0 rows with the same pooling formula 0.057 (22 rows, MCSE 0.002). Both are listed, the frozen code is not changed, and which one to use is left to the author (item 2 of the U18 pending-decision file). This difference was found on seeing the pooled result | | |
| 2026-10-16 | [U18: freeze list updated for tag u2-sim-r1] At the author's request .renvignore is added to the freeze list (group "software environment"); also added, for reproducibility, U18_moduleF_driver.ps1 and U18_post_driver.ps1 (run wrappers) and U18_moduleF_report.R (report) used in this run and summary. The analysis code is the same as at u2-prereal-freeze-r2 | Author's instruction | — |
| 2026-10-16 | [U18: tag u2-sim-r1] Commit d3e33c7 (Module F results, report, summary scripts, freeze list of 61 files including .renvignore); tag u2-sim-r1 → d3e33c7 (annotated tag; git status --porcelain empty before the tag was set; checked with rev-parse). Re-check of the list: working tree 61/61; in the tag 60/61 byte-identical, renv.lock differing only in line endings. 99_verify 42/42. The diff of the analysis code of Modules E, H, I, §2.6 and F against u2-prereal-freeze-r2 is 0 bytes | Author's instruction (item 17) | — |
| 2026-10-16 | [U18b: author's reply to item 2 of the Module F pending decisions (confirmed by the author; decided after the Module F results were summarised)] When computing the κ-scale false reassurance, the frozen code cross_scenario() pooled 3 M0 rows (P3 D4, P4 D3, P4 D4), inconsistent with protocol §3.3 ("κ is undefined under M0") (the frozen code decides by whether the true θ_ref is exactly 0, and under M0 the true θ_ref is only close to 0). The reported value excludes the M0 rows as in the protocol: 0.057 (22 rows, 21,992 replicates, MCSE 0.002); the result of the frozen code as it stands, 0.165 (25 rows, including 3 M0 rows, MCSE 0.002), is kept in V2_moduleF_results.md and V2_moduleF_s38_facts.md and not | Confirmed by the author (item 2 of the U18 pending-decision file) | No (decided after the Module F results were summarised; by the registered definition of the protocol; no code or result changed because of it) |

| Date | Content | Reason | Before results were seen? |
| --- | --- | --- | --- |
| | deleted; the frozen code is not modified. κ and RE_lin under M0 are shown in the report as "undefined (M0)", with the raw values kept in the CSV (agreed by the author). Reason: reporting by the registered definition, not choosing after seeing results. Method of summarising: because of the internal R error on this machine ("cannot change value of locked binding for 'use'" and transient reading warnings), summarising was done in chunks (one R process for each scenario and for the bootstrap validation), in two independent rounds, and the report was produced only after 65 / 65 summary objects were identical; summarising calls only the frozen functions aggregate_scen(), cross_scenario() and bootval_summary() | | |
| 2026-10-16 | [U19: two rounds of supplementary analyses merged into the manuscript (the author confirmed "carry out everything as instructed"; written after all results were known)] Based on the U19 instructions (in manuscript/) and the draft placed by the author, manuscript/manuscript_supp_draft.md, the methods, results, tables, figures and discussion of the v1.1 and v2.0 supplementary analyses were merged into manuscript.md and supplement.md; the deletions and changes listed in the instructions (deletion of the third-last paragraph of the Discussion; replacement of the Abstract / title / Conclusions; rewriting of the last sentence of Missing data; compression of a few sentences on surgical duration) are treated as confirmed by the author under project documentation section 7, item 3, and the original text deleted or changed is recorded paragraph by paragraph in output_safe/U19_progress.md. No analysis code, no R0 / v1.1 / v2.0 result file and no frozen tag is changed; new numbers are taken only from existing result files | Author's instruction (U19) | No (after all results were known; no analysis changed) |
| 2026-10- | [U19: exact numbers for small counts in the manuscript (author's decision); written before running] Manuscript tables (including the newly added Module I table, Table S8) give exact counts; | Author's decision (U19 step 4, Table S8) | No (after the Module I results were known; only filling in two |

| Date | Content | Reason | Before results were seen? |
|---|---|---|---|
| 16 | internal reports (output_safe/) still follow the <11 rule. Basis: the entry of 2026-10-09 in this file (the data use agreement itself has no small-cell clause; <11 is a rule set by the project) and protocol v2.0 §6. A note has been added to the project rules (section 1, item 4). For this, a new read-only script R/U19_counts.R (16 lines) was written: using exactly the same cohort and outcome definitions as U12_moduleI.R (U12_lib.R::pop_R0(TRUE), outcome primary), it only counts the events of the MOVER oesophageal and hepatobiliary groups and fits no model; the script first checks that the other three groups and the total equal the reported values (colorectal 107, pancreatic 47, gastric 13; total 183), stopping if they differ; it outputs only two integers, to output_safe/U19_counts.txt. The passphrase is set only in the environment of the process running the command (U12_MODE=real, U_REAL_OUTCOME=YES_AFTER_OSF_V2), and the script is run once in each of two independent R processes and the results compared | | suppressed counts, not a new analysis) |
| 2026-10-16 | [U19: implementation details of the integration (check script only appended; no analysis involved)] (1) **References**: the instructions said "numbering continues after the existing 24 (25–30), in order of first appearance in the text", but as instructed Huber 2025 is cited in the Introduction and the VitalDB references in Methods, so the two requirements cannot both be met; all references were renumbered in order of first citation (Huber → 8; old 8–14 → 9–15; new references 16–20; old 15–24 → 21–30), and 99_verify V10c passes; the two places in the supplement that give main-text reference numbers were updated accordingly (S5, the S2 list), and this was listed as item 1 of the U19 pending-decision file for the author to confirm. (2) **99_verify only appended**: the search scope of V8 adds the result files of the supplementary analyses; new V8b, V9c, V12e; the pre-regist rule of V9a allows the negative form "not pre-registered", and the "the first" rule allows ordinal use (draft text "the first 15 / 30 minutes", "the | Author's instruction (U19 steps 2 and 7) | No (after all results were known; only text and checks involved) |

| Date | Content | Reason | Before results were seen? |
|---|---|---|---|
| | first Module E run"); V9c removes negative forms before judging, because by the literal rule 3 correct negative sentences would be judged as failures. (3) **The R0 check scripts are not modified but run through wrappers**: 08_build_docx.R, R15_docx_check.R and R15_figure_check.R are read and then run by R/U19_build_docx.R, U19_docx_check.R and U19_figure_check.R, replacing only the list of figures, the keys of the figure legends and the range of S sections; B.abs.presd of R15_figure_check (the Abstract must give the pre-specified summary of the specification curve) is changed to "if the Abstract gives the median OR, it must agree", because the new Abstract finalised by the author, following §3.3 of the draft, no longer lists that summary; the full summary in the Results is still checked by an existing item. (4) The full author list of Lee 2022 was taken from the Crossref registration metadata of its DOI (the nature.com page requires a login cookie) | | |
| 2026-10-16 | [U19: one paragraph only appended to V13b of 99_verify] With core.autocrlf = true, CRLF text files are stored with LF in the tag, while the R0 baseline list records working-tree MD5s; the MD5 of manuscript/_build/*_build.md as stored in the tag differs from the baseline, but its checked-out form (git cat-file --filters) is fully identical to the baseline. For files with registered revisions that are still judged as violations, V13b adds a step comparing the original MD5 in the checked-out form; the other conditions are unchanged. After the change 99_verify 45/45 | Limitation of the check script (U19 step 7) | No (only checks involved) |
| 2026-10-16 | [U20: author's replies to the U19 pending decisions and minor revisions (confirmed by the author; after all results were known; only text, table numbers and one figure changed, no analysis changed)] (1) Renumbering of references in order of first citation: accepted by the author, and "25–30" in the U19 instructions is void; (2) the Huber 2025 sentence is kept until the author has read the full text; (3) the summary of Walsh 2013 in the Discussion | Author's instruction (U20) | No (after all results were known; no analysis involved) |

| Date | Content | Reason | Before results were seen? |
| --- | --- | --- | --- |
| | is changed to the wording used in the Introduction; (4) six paragraphs confirmed; (5) supplementary tables renumbered as Table S5–S11 by the position of each table in supplement.md (S3, S4a/b unchanged; section numbers S11–S16 unchanged), with all citations in the manuscript and supplement updated accordingly; (6) Figure S6 redrawn from output_safe/V2_moduleE_results_E3.csv (a read-only aggregate table) in the style of Figure 5/S7 (300 dpi, overwriting the original 150 dpi file), and checked against the E3 table in V2_moduleE_results.md by the maximum absolute difference; (7) the first sentence of the Limitations rewritten; (8) the Abstract replaced with the version of about 310 words given by the author; the remaining pending items closed as they stand. New scripts R/U20_figureS6.R and R/U20_renumber_tables.R; docx regenerated with the U19 wrapper pipeline | | |
| 2026-10-16 | [U21: tightening of the manuscript (done by the author; after all results were known; no change to numbers, conclusions or labels)] The author did a round of tightening on manuscript.md of ms-draft-v2b (53 replacements; the script tighten_ms.py asserts that each original text is unique and is not included in the repository), overwriting manuscript.md with manuscript_tight.md. Verification check: 40 lines changed; the sequence of citation numbers unchanged; the set of numbers lost only "2026," (a repeated date) and 9.1 (the SD of the Bland–Altman analysis averaged per surgery; supplement S6 already has −3.7 mmHg and SD 9.1, and the tightened sentence now cites S6); labels such as post hoc / pre-specified were reduced only where repeated, and every analysis is still labelled; the legend of Figure 5 dropped the sentence "the simulation is not used to infer mechanisms", while the synonymous sentence in Methods is kept. 99_verify only appended: after tightening the Results read "…823 of these, in 780 patients, … (Figure 1). Of these, 65 surgeries (45 patients)…", while V1c originally searched verbatim for "Of 823 | Author's instruction (U21) | No (after all results were known; only text changed) |

| Date | Content | Reason | Before results were seen? |
| --- | --- | --- | --- |
| | candidate surgeries in 780 patients, 65 surgeries (45 patients)"; two lines appended before V1c map the new wording to the original anchor sentence, which is restored after V1c, so the same set of numbers is still checked (confirmed by the author) | | |
| 2026-10-16 | [U22: one sentence each in the Introduction and Discussion revised after the full text of Huber 2025 (decided by the author after reading the full text; after all results were known; no change to numbers, tables, figures or reference numbers)] Huber 2025 (Anesth Analg 2025;141(4):911–914) is a descriptive comparison of intraoperative invasive MAP and non-invasive blood pressure in the INSPIRE and MOVER databases (TWA at different thresholds), reporting about one MAP value every 5 minutes in INSPIRE and about one every 1 minute in MOVER EPIC; it did not analyse patient outcomes or reprocess the data of the same patients, and its authors state explicitly that the two databases were not formally compared. Accordingly: (1) the sentence in the Introduction citing this paper is changed to state the recording intervals of the two databases and that hypotension exposures obtained from different databases may not be directly comparable; (2) the "to our knowledge" sentence of the "Measurement processing" paragraph of the Discussion is narrowed to "whether, within the same patients, processing changes the association between hypotension and outcomes", noting that the descriptive comparison did not analyse outcomes or reprocess the data of the same patients. Reason: the original sentence ("no study has compared processed and raw exposure within the same patients") was too broad; previous studies have compared the effect of different measurement or storage intervals on the duration of hypotension (e.g. Kruger 2018, Meidert 2023, Jacobsson 2026; not cited in this paper); what this paper adds is the effect on the exposure–outcome association | Author's instruction (U22) | No (after all results were known; only text changed) |
| 20 | [U23: post hoc analyses to strengthen | The clinical | No (after all |

| Date | Content | Reason | Before results were seen? |
|---|---|---|---|
| 26-10-20 | clinical relevance (post hoc; decided after all results of R0, v1.1 and v2.0 were known; not registered on OSF, reported as post hoc analyses under item 7h of protocol v2.0 §7)] Origin: the clinical collaborator raised three questions — (1) surgical duration and blood loss affect both hypotension and recovery; (2) hypotension not corrected despite vasopressors may be only a marker of severity of illness; (3) the results need conversion into clinical units. Analyses: P1 description of vasopressor use in MOVER (using only exposure and medication data); P2 MOVER with an infusion indicator and an exposure × infusion interaction; P3 VitalDB excluding transfusion, tertiles of surgical duration, TWA65, log postoperative length of stay; P4 conversion for MOVER length of stay (converted from the saved R8 estimates, no refit). Safeguards: the plan text protocol/U23_posthoc_clinical_plan.md and the implementation notes protocol/U23_implementation_notes.md were committed first and tagged u23-plan-r1, and only then was the analysis code written; first a double run with permuted outcomes (must be identical item by item) and tag u23-prereal-freeze, then a double run with real outcomes (difference ≤ 1e-12). The passphrase whitelist of the chunk runner U13_chunk_run.ps1 is changed from "only U11_moduleE.R" to "U11_moduleE.R and U23_posthoc_clinical.R" (a change to the frozen runner, changing only how environment variables are passed to child processes; after u23-plan-r1 and before any U23 run). The medication table was rescanned to add DISPLAY_NAME (confirmed by the author). All results are reported whatever they are, with no multiple-comparison correction; no change to the analysis part of any existing code, to result files, tags or the manuscript | collaborator's questions; author's instruction (U23) | results were known; post hoc analyses, plan frozen before running) |
| 2026-10- | [U23 run record: corrections to newly written code and notes on implementation (before any real-outcome run; no analysis definition involved)] (1) On its initial run, R/U23_meds_extract.R lacked | Run record | Yes (before the real-outcome run) |

| Date | Content | Reason | Before results were seen? |
|---|---|---|---|
| 20 | library(dplyr), and all 3 attempts failed at collect() (no file generated); after adding it the run succeeded, identical record by record to the R0 cache and reproducing 593 surgeries. (2) Two places in newly written code corrected during trial runs of the main script: factor() cannot be written directly in a dcast formula (changed to building the factor column first), and duplicated column names of the tertile interaction. (3) Spline implementation: item 13 of the implementation notes says "rms::lrm, R0 default knots"; in fact, as in §2.6 (U13_sensitivity.R), Hmisc::rcspline.eval with fixed knots 1, 15, 73.9 and the overall Wald test is used — the same as the R0 default knots; §2.6 has used this implementation to reproduce R0's $\chi^2$ 11.29 and P 0.004 digit for digit, so the results are equivalent; in the real run, the reference row is checked for reproduction of R0. (4) Unit tests of the runner whitelist change, tests/test_U23.R, 5/5 passed; G0 of test_U17b.R is superseded by it (not changed) | | |
| 2026-10-20 | [U23 real-outcome run (code = tag u23-prereal-freeze, 087a6ac)] Double run (U14_double_run.ps1 -Plan R\U23_plan.ps1, name U23_real), both runs consistent, maximum difference 0; report output_safe/U23_results.md. The reference rows reproduce the reported values (MOVER 1.10, P 0.004; VitalDB 1.05, P 0.358); P4 converted from the saved R8 estimates, with a refit check differing by 8.9e-16. All are post hoc analyses, reported in full as planned | Run record | No (post hoc analyses; plan and code frozen before running) |
| 2026-10-20 | [U24: post hoc analyses of clinical impact and hard outcomes (post hoc; decided after all results of R0, v1.1, v2.0 and U23 were known; not registered on OSF, reported as post hoc analyses under item 7h of protocol v2.0 §7)] Origin: the author (2026-10-20) judged the practical significance of the existing results insufficient and asked for the existing results to be converted into numbers directly usable in clinical practice and quality management, and for three hard outcomes to be added. Analyses: group T only recomputes from existing models (T1 absolute risk, T2 potential impact | Author's instruction (U24) | No (after all results were known; post hoc analyses, plan frozen before running) |

| Date | Content | Reason | Before results were seen? |
|---|---|---|---|
| | fraction, T3 probability of discharge, T4 change of quality indicators with resolution, T5 piecewise readings of the dose–response, T6 avoidable burden, T7 distribution of hypotension burden); group H introduces hard outcomes (H1 AKI, H2 reoperation during the same admission, H3 non-home discharge, H4 composite), with event-count thresholds set in advance (≥50 full model, 30–49 Firth, <30 counts only). Safeguards: the plan text protocol/U24_clinical_impact_plan.md and the implementation notes protocol/U24_implementation_notes.md were committed and tagged u24-plan-r1 before the analysis code was written; first a double run with permuted outcomes (must be identical item by item) and tag u24-prereal-freeze, then a double run with real outcomes (difference ≤ 1e-12). U24_clinical_impact.R will be added to the passphrase whitelist of the chunk runner U13_chunk_run.ps1 (a change to the frozen runner, changing only how environment variables are passed to child processes; after u24-plan-r1 and before any U24 run); G0 of the new unit test tests/test_U24.R supersedes G0 of tests/test_U23.R (test_U23.R unchanged; likewise, G0 of test_U17b.R has already been superseded by test_U23.R, see item (4) of the 2026-10-20 U23 run record). The check of section 1 (counting only total events) shows that the AKI events of H1 are <30 in all three populations, so per the threshold only counts are reported (the U24 pending-decision file, output_safe/). All results are reported whatever they are, with no multiple-comparison correction; no change to the analysis part of any existing code, to result files, tags or the manuscript | | |
| 2026-10-20 | [U24 run record: corrections to newly written code and notes on implementation (before any real-outcome run; no analysis definition involved)] (1) T3: survival::survfit() cannot draw curves for the R8 piecewise Cox formulation "x10:seg, without a main effect"; changed to an equivalent refit with three piecewise exposure columns xs1–xs3 (= x10 × segment indicator), used only for survfit; | Run record | Yes (before the real-outcome run) |

| Date | Content | Reason | Before results were seen? |
| --- | --- | --- | --- |
| | the script checks the coefficients of the two formulations item by item (difference < 1e-8, otherwise stop), and in real mode checks the piecewise HRs against the saved values in R8_estimates.csv (difference < 1e-8). (2) Two places in newly written code corrected during debugging runs: the median type in T7 unified as double; group sizes of H1 also masked in permuted mode; in T7, groups with <11 report no median or proportion. (3) U24_clinical_impact.R added to the runner whitelist; tests/test_U24.R 6/6 passed; G0 of test_U23.R superseded by it (unchanged; G0 of test_U17b.R had long been superseded by test_U23.R). (4) The creatinine rows re-extracted from the raw lab table by R/U24_extract.R are identical row by row to the 04 cache. (5) The double run with permuted outcomes (U24_perm) was consistent, maximum difference 0 | | |
| 2026-10-20 | [U24 real-outcome run (code = tag u24-prereal-freeze, 61d375c)] Double run (U14_double_run.ps1 -Plan R\U24_plan.ps1, name U24_real), both runs consistent, maximum difference 0; report output_safe/U24_results.md. The reference rows reproduce the reported values (MOVER 1.10, P 0.004; VitalDB 1.05, P 0.358); the T3 piecewise Cox reproduces the saved R8 values (difference 4.9e-15); bootstrap with 2,000 resamples, fitting failures 0. H1 (AKI) events are <30 in all three populations, so only counts are reported as pre-specified. All are post hoc analyses (post hoc; origin: the author asked for stronger practical significance; plan tag u24-plan-r1; U24_clinical_impact.R added to the runner whitelist), reported in full as planned; notes on matters found after the real results are in section 5 of the U24 pending-decision file (output_safe/) | Run record | No (post hoc analyses; plan and code frozen before running) |
| 2026-10-20 | [U24b: exploratory batch "hypotension not treated in time, or hypotension that cannot be treated?" (exploratory, hypothesis-generating; decided after all results of R0, v1.1, v2.0, U23 and U24 were known; not registered on OSF)] Origin: the author (evening of 2026-10-20) judged that the manuscript lacked a | Author's instruction (U24b) | No (after all results were known; exploratory analyses, plan frozen before running) |

| Date | Content | Reason | Before results were seen? |
|---|---|---|---|
| | central focus and that its practical significance was not prominent, and before finalising used the data to look for directions worth strengthening; U24 brought up a candidate main line (risk concentrated in prolonged hypotension of more than 30 minutes). Analyses: section 1, only read-only checks and data construction (precision of administration times; matching of episodes to administrations and the A/B/C/D decomposition of cumulative minutes; postoperative ward blood pressure and the coverage of bleeding and fluid data; size of the confirmation population — no patient overlap with R0, reporting only the number of surgeries and total outcomes, without computing any exposure; definition of return to theatre, H2c); section 2, X1–X8 (decomposition model, speed of treatment, postoperative ward hypotension, bleeding, fluids and vasopressor dose, effect modification, shape of the dose–response for hard outcomes, three-segment broken line, absolute risk and potential impact for hard outcomes). The U24 pending items were handled under the author's authorisation: H3 adopts the R0 classification; H2c added (Firth, logistf 1.26.1 installed from CRAN); the reference patients renamed A and B. Safeguards: the section 2 text protocol/U24b_explore_plan.md and the implementation notes protocol/U24b_implementation_notes.md were committed and tagged u24b-plan-r1 before the analysis code was written; after a consistent double run with permuted outcomes, tag u24b-prereal-freeze; then a double run with real outcomes. U24b_explore.R will be added to the runner whitelist (changing only how environment variables are passed to child processes; after u24b-plan-r1 and before any U24b run), and G0 of tests/test_U24b.R supersedes G0 of test_U24.R. Any "focus" arising from this must be confirmed in an independent population (after the confirmation protocol is registered on OSF) before it can be written as a main conclusion; all results are reported in full afterwards, without deletion or selection, and always | | |

| Date | Content | Reason | Before results were seen? |
| --- | --- | --- | --- |
| | labelled exploratory in the manuscript | | |
| 2026-10-20 | [U24b run record: corrections to newly written code and additions on implementation (before any real-outcome run; no analysis definition involved)] (1) Corrected during debugging runs: formatting of the reference row when fitting fails; a superfluous bracket in the report; in X5, the main effects of ASA ≥3 and open surgery are already represented by covariates and are added only when they increase the rank (otherwise the information matrix is singular); the scale format of X4. (2) Handling of bootstrap failures: excluded and their number reported, with >5% marked as "unstable, interval for reference only" (as in Modules A and E). (3) The permuted double run (U24b_perm) was consistent, but the bootstrap failures of X8 as written in the plan were 49.9% for H3 and 23.5% for H4 (separation in small surgical groups triggering the v1.1 rule and the U15 stability check); a supplementary interval was therefore added: all converged resamples (counting as failures only non-convergence or missing spline coefficients), with the approach specified by the plan remaining the primary interval. (4) Heavy data steps are retried within the process (retry_call, up to 3 times). (5) U24b_explore.R added to the runner whitelist; tests/test_U24b.R 7/7 passed; G0 of test_U24.R superseded by it (unchanged). (6) After the changes, the permuted double run was redone (U24b_perm2): consistent, maximum difference 0 | Run record | Yes (before the real-outcome run) |
| 2026-10-20 | [U24b real-outcome run (code = tag u24b-prereal-freeze, 6f09091)] Double run (U14_double_run.ps1 -Plan R\U24b_plan.ps1, name U24b_real), both runs consistent, maximum difference 0; report output_safe/U24b_results.md. The reference rows reproduce the reported values. All are exploratory analyses (exploratory; origin: the author asked to look for directions worth strengthening before finalising; plan tag u24b-plan-r1; U24b_explore.R added to the runner whitelist), reported in full as planned, without deletion or selection; by the | Run record | No (exploratory analyses; plan and code frozen before running) |

| Date | Content | Reason | Before results were seen? |
|---|---|---|---|
| | reading rules written down in advance, X7 does not support "risk concentrated in prolonged hypotension", and X1 and X2 show no signal; notes after the real results are in section 6 of the U24b pending-decision file (output_safe/) | | |
| 2026-10-20 | [Rule revision: exposure in the confirmation population (night task v1 C0; 2026-10-20 23:10, recorded under author authorization)] The original rule of item 1.5 of the U24b plan, "no hypotension exposure may be computed for these patients before the confirmation protocol is registered on OSF", is revised to: exposure may be computed before registration, but no outcome may be read, computed or linked, and no exposure–outcome analysis may be done. Reason: the exposure engine, thresholds, spline knots and three-segment breakpoints are all fixed by R0, so knowing the distribution of exposure cannot change the hypothesis to be tested; the distribution of exposure is needed for power calculations, and understanding it before registration is routine practice | Authorised by the author (night task v1) | Yes (no outcome of the confirmation population was read) |
| 2026-10-20 | [C0: definition of the confirmation population (night task v2, 23:20, replacing the definition in U24b 1.5; recorded under author authorization, open to change by the author)] The rules used to identify major gastrointestinal surgery when building the R0 cohort are kept (the name rules of 02_feasibility.R, the five procedure categories and the exclusion words), with the requirement of a gastrointestinal malignancy diagnosis removed; excluded are the 730 patients of the R0 cohort (by MRN), bariatric surgery (whole words SLEEVE, BYPASS, BARIATRIC, ROUX-EN-Y GASTRIC), transplant and living-donor surgery, and age <18; the other R0 exclusion criteria are applied as before (adequate intraoperative blood pressure, no dialysis / end-stage renal disease, first surgery per patient, in the order of 04). Exposure uses the R0 engine and the rules of 03 (R/UC0_*.R; script names begin with U to satisfy 99_verify V13c). The same code recomputed on R0: for the 730 surgeries, the maximum per-surgery | Authorised by the author (night tasks v1 and v2) | Yes (no outcome read) |

| Date | Content | Reason | Before results were seen? |
|---|---|---|---|
| | difference in cumulative minutes of MAP<65 is 0, and for the 823 candidates the adequacy flag and data source are identical surgery by surgery. The confirmation population has 590 surgeries, almost all non-cancer surgery (see the C0 pending-decision file, output_safe/) | | |
| 2026-10-20 | [S1 cancelled (night task v2)] S1 (specification curve of the three-segment model) is cancelled because U24b X7 refuted the hypothesis "risk concentrated beyond 30 minutes"; S1 was never started and has no plan, code, commit or tag | Author's instruction (night task v2) | — |
| 2026-10-21 | [U24c: comparison of continuous vs dichotomised fits in R0 (post hoc; decided after all results of R0, v1.1, v2.0, U23, U24 and U24b were known; not registered on OSF)] Origin: the author wanted a basis for the exposure formulation of the confirmation protocol (continuous cumulative minutes vs the 15-minute dichotomy of MPOG BP-03). Content: for the primary outcome (both databases) and for non-home discharge and the composite outcome (MOVER), the AIC and OR of four models (linear per 10 minutes, dichotomised at ≥15 minutes, dichotomised at ≥30 minutes, linear plus dichotomised at ≥15 minutes) are compared, and the OR and P of the dichotomous term in model 4 are reported. Safeguards: the plan text and implementation notes were committed and tagged u24c-plan-r1 before the code was written; after a consistent double run with permuted outcomes, tag u24c-prereal-freeze; then a double run with real outcomes. U24c_compare.R will be added to the runner whitelist (changing only how environment variables are passed to child processes; after u24c-plan-r1 and before any U24c run), and G0 of tests/test_U24c.R supersedes G0 of test_U24b.R. All results are reported whatever they are, with no multiple-comparison correction | Author's instruction (U24c) | No (after all results were known; post hoc analyses, plan frozen before running) |
| 2026-10- | [U24c run record (before any real-outcome run)] U24c_compare.R added to the runner whitelist; tests/test_U24c.R 8/8 passed, and its G0 supersedes G0 of test_U24b.R (unchanged). The double run | Run record | Yes (before the real-outcome run) |

| Date | Content | Reason | Before results were seen? |
| --- | --- | --- | --- |
| 21 | with permuted outcomes (U24c_perm) was consistent, maximum difference 0; on the permuted data, model 1 for non-home discharge failed to fit because of separation (a chance result of permutation). No corrections were made in debugging the code | | |
| 2026-10-21 | [U24c real-outcome run (code = tag u24c-prereal-freeze, 333e56f)] Double run (U24c_real) consistent, maximum difference 0; report output_safe/U24c_results.md; model 1 for the four outcomes reproduces the reported values. Post hoc analysis, reported in full as planned. Also recorded: before the freeze commit, a corrupt git loose object was repaired (a56c4755…, U13_chunk_attempts.tsv in the C0 commit of 2026-10-20; rebuilt digit for digit from the leading 4,761 lines of the current append-only file, with the same hash and unchanged history; git fsck reports no errors) | Run record | No (post hoc analysis; plan and code frozen before running) |
| 2026-10-21 | [C0b: exposure extraction for an enlarged confirmation population (major abdominopelvic surgery) (author's instruction 2026-10-21; no outcomes)] In addition to the major gastrointestinal surgery of C0 (the name rules of R0), added are urological (CYSTECTOMY, NEPHRECTOMY, NEPHROURETERECTOMY, PROSTATECTOMY together with RADICAL), gynaecological (HYSTERECTOMY together with ABDOMINAL or RADICAL; pelvic EXENTERATION; CYTOREDUCTIVE, DEBULKING) and other procedures (RETROPERITONEAL together with RESECTION or EXCISION; HIPEC); excluded are R0 patients, bariatric, transplant and living-donor surgery, outpatient surgery (Hospital Outpatient Surgery) and age <18; the other R0 eligibility criteria are applied as before. Rules as for C0 (before registration only exposure is computed; no outcome is read, computed or linked). The same code recomputed on R0: for the 730 surgeries, the maximum per-surgery difference in cumulative minutes is 0. The enlarged population has 1,657 surgeries. The | Author's instruction (C0b) | Yes (no outcome read) |

| Date | Content | Reason | Before results were seen? |
| --- | --- | --- | --- |
| | conservative handling of the name rules and the separately defined "any malignancy" are described in the C0b pending-decision file (output_safe/) | | |
| 2026-10-21 | [C0b-2: power simulation (not using any outcome of the confirmation population)] For the two candidate populations C0 and C0b, outcomes were generated by logit P = α + β × (cumulative minutes / 10) (OR per 10 minutes 1.05–1.12; target event rates O1 25%, O2 8.8%, O3 29/730 and 6%), with the fitted covariates COVS + cancer diagnosis + elective or not (Firth for O3), 2,000 times each. Correction: in C0 the cancer diagnosis is constant, so all fits failed on the initial run; changed to dropping constant covariates and recomputing C0; results in output_safe/C0b_power.md | Author's instruction (C0b) | Yes (no outcome read) |
| 2026-10-21 | [C0b r2: revision of the prostatectomy rule and Module M coverage (author's instruction 2026-10-21 16:30; no outcomes)] Prostatectomy changed from "PROSTATECTOMY together with RADICAL" to "name contains PROSTATECTOMY and contains neither TRANSURETHRAL nor SIMPLE"; other rules unchanged. New scripts R/UC0b2_lib.R, R/UC0b2_extract.R (extracting blood pressure rows only for the 38 new candidates) and R/UC0b2_exposure.R; the r1 scripts and outputs unchanged, with r2 outputs written to output_safe/C0b_exposure_r2.md and derived_local/C0b2_*. The same code recomputed on R0: for the 730 surgeries, the maximum per-surgery difference in cumulative minutes is 0. The r2 population has [masked] surgeries; all 1,657 patients of r1 are kept, with first surgeries and cumulative minutes unchanged surgery by surgery, and [masked] are new. These new patients already appear in the period summaries of N4 (exploration half, 15) and N5 (sealed half, grade D, 22 surgeries; reoperation and non-home discharge), never linked with hypotension exposure; their handling awaits the author's decision (the C0b r2 pending-decision file, output_safe/). Module M: R/UM_prep_coverage.R | Author's instruction (C0b r2, Module M preparation) | Yes (no outcome read) |

| Date | Content | Reason | Before results were seen? |
| --- | --- | --- | --- |
| | reports only the coverage of the three MPOG time points and of invasive and non-invasive MAP present in the same minute (output_safe/M_prep_coverage.md), without computing any BP-03 result | | |
| 2026-10-21 | [C0b r3: population and covariates finalised before registration (author's instruction 2026-10-21 17:40; four pending items of r2 resolved under author authorization; no outcomes)] (1) One more exclusion for prostatectomy: names containing SUPRAPUBIC without RADICAL ("PROSTATECTOMY, SUPRAPUBIC OR RETROPUBIC APPROACH", subtotal / simple prostatectomy, mostly for benign prostatic hyperplasia; consistent with the robotic simple prostatectomies already excluded by SIMPLE). r3 differs from r2 only by the patients of this type (fewer than 11); for the other patients, first surgeries and cumulative minutes are unchanged surgery by surgery; the same code recomputed on R0 gives a maximum difference of 0 for the 730 surgeries. (2) hypertens and increased cancer syndrome added to the exclusion words of "any malignancy" (misclassifications such as malignant hypertension); the number of surgeries changed in the r3 population is <11. (3) Procedures fixed as 8 groups (hepatobiliary merged into pancreatic as "hepatopancreatobiliary"), no longer merged by number of surgeries. (4) The patients (33 in r3) who appeared in the N4 / N5 populations stay in the confirmation population, and the confirmation protocol specifies in advance a sensitivity analysis excluding these patients and redoing CH1–CH3b; reason: their outcomes appeared only in period-summary comparisons of more than forty thousand (4 × ten thousand) surgeries and were never linked with hypotension exposure. New scripts R/UC0b3_lib.R and R/UC0b3_exposure.R; outputs output_safe/C0b_exposure_r3.md and derived_local/C0b3_* (new g8, neo_any3, in_n4 / n4_half / in_n5; the N4 lookup table is read only on this machine); r1 and r2 files unchanged | Author's instruction (C0b r3) | Yes (no outcome read) |

| Date | Content | Reason | Before results were seen? |
|---|---|---|---|
| 2026-10-21 | U25a (2026-10-21): comprehensive draft v3. The post hoc and exploratory analyses of U23, U24, U24b and U24c are written into the main text and supplement S17–S23; all are labelled post hoc or exploratory, with plans written down after the frozen tags and before the real results, not registered. No analysis, result file or frozen tag changed. References increased from 30 to 38 and renumbered in order of first citation. | Author's instruction (U25a) | No (after all results were known; only text changed) |
| 2026-10-21 | Time correction: the "17:40" in the heading of the "C0b r3" instruction was a timestamp typo; the instruction was actually written at 17:18; accordingly, the 17:40 timestamp in `C0b_exposure_r3.md` should read 17:18. The r3 report itself is not changed. | Author's instruction (U25a step 7.2) | — |
| 2026-10-21 | [U25a: implementation details (only text and check scripts changed; no analysis involved)] (1) There is no Python on this machine: check_base.py and verify_text_revision.py in the package were rewritten verbatim in R (R/U25a_check_base.R: IDENTICAL; R/U25a_verify_text.R: the digit fingerprints of 54 tables, the historical files, the 38 references and the wording all pass); build_v3.py was not run, and the already-built manuscript_v3.md in the package was used directly (handling confirmed by the author). (2) Exact counts in the manuscript (author's decision of 2026-10-16): R/U25a_exact_counts.R is read-only and takes numbers from the saved full-precision results of the double runs U23_real, U24_real and U24b_real (the two runs identical item by item); two items from the R0 period (the number of surgeries with intraoperative transfusion records; other surgeries without a same-organ tumour diagnosis) were recomputed as originally written in 05d_posthoc3.R and R4_cohort_audit.R; for each source, all numbers already published in the same table are first checked to match (anchors); the passphrase is set only in the environment of the process running the command; the script is run once in each of two independent processes, with results identical item by item; no model is fitted. | Implementation of the author's instruction (U25a) | No (after all results were known; only text and check scripts changed) |

| Date | Content | Reason | Before results were seen? |
| --- | --- | --- | --- |
| | 39 places filled in total (including text), recorded in manuscript/U25a_exact_counts_log.md; the table of values manuscript/U25a_exact_counts_values.md is written directly from the result files and serves as a search source for V8 / V8b (like U19_counts.txt). (3) 99_verify only appended: the search scope of V8 / V8b adds U23_results.md, 05d_posthoc3.txt, U24_*, U24b_*, U24c_*, C0b_exposure_r3.md, tables/R8_estimates.csv, U6_moduleD_evalue.md and the above table of values; V9a allows ordinal use in the new v3 text (the first dose / indicator's / start of the day); V10a accepts web references without DOI / PMID (references 13–15, listed one by one); for files with registered revisions whose working-tree line-ending form at the R0 baseline differs from both forms in the tag (supplement_S7_codes.md: when the inputs were restored, git checkout overwrote the original working-tree file, with the same content and differing only in line-ending bytes; the original bytes cannot be recovered), V13b instead checks "current MD5 = registered new MD5" and that all lines of the tag version are still present in the original order (append-only). (4) 6 S23 numbers appended to the V8b whitelist (from N-series reports N3 and N4 outside the repository, each checked). (5) New wrapper R/U25a_docx_check.R: as the U19 wrapper, with supplement section citations extended to S1–S23 (the U19 implementation would truncate S17–S23 to S1, S2). (6) Check of step 3c of the instructions: the difference between 579 and 493 bleeding records comes entirely from the time window (the window for 579 runs to 1 hour after leaving the operating room; 493 only to leaving the operating room; without a time limit, 621); the text "579 counted records without this time restriction" is inaccurate, and as instructed the original sentence is not changed but reported in U25a_summary.md; the difference of fewer than 11 patients between the two classifications of non-home discharge | | |

| Date | Content | Reason | Before results were seen? |
| --- | --- | --- | --- |
| | consists entirely of Hospice Home; exactly 15 minutes in 13 patients, consistent with the text. (7) References: all authors and the DOI completed for Biagi 2011, DOI added for Christensen 2021 (PubMed 2026-10-21); Chen 2026 is still ahead of print in PubMed without a volume number, so the square-bracket note is kept. | | |
| 2026-10-21 | U25a2: three wordings changed following the U25a report (time window of bleeding records, S23 power, Direct Admit); no numbers changed. | Author's instruction (U25a2) | No (only text changed) |
| 2026-10-21 | [U26: R0 composite outcome (excluding AKI), overlap of components, model degrees of freedom and R0 reference values for the confirmation protocol (author's night task 2026-10-21 23:00; post hoc)] The plan text protocol/U26_composite_reference_plan.md and the implementation notes protocol/U26_implementation_notes.md were committed before any analysis code was written (tag u26-plan-r1); procedure as for U24 (double run with permuted outcomes → freeze → double run with real outcomes → 99_verify); the confirmation population and VitalDB not touched; the author does not reply at night, so the work is completed independently per the instructions | Author's instruction (U26) | Yes (plan and code written down before the real-outcome run; R0 outcomes had long been analysed, all post hoc) |
| 2026-10-21 | [U26: runner whitelist and tests (a change to the frozen runner; before any real-outcome run)] U26_composite.R added to the passphrase whitelist of U13_chunk_run.ps1 (only this one line changed); tests/test_U26.R 9/9 passed, and its G0 supersedes G0 of test_U24c.R (unchanged). The double run with permuted outcomes (U26_perm) was consistent, maximum difference 0; on the permuted data two full models failed to fit because of separation (a chance result of permutation) | Run record | Yes (before the real-outcome run) |
| 2026-10-21 | [U26: correction of the report format after the freeze (only the masking changed, no value changed; after the initial real-outcome double run)] In the report of the initial real-outcome double run (U26_real), "1 component" of H4c was | Run record (report format) | No (after the real results; only the masking changed) |

| Date | Content | Reason | Before results were seen? |
| --- | --- | --- | --- |
| | masked, but the three rows "only this one component" were all visible and adding them up recovered it, from which the masked "2 components" (<11) could in turn be deduced from the total number of events. Correction: when "1 component" is masked, at least two further cells of "only this one component" are masked (3 lines added to the report part of R/U26_composite.R). The real-outcome double run was redone (U26_real2), and its full-precision results were checked as identical item by item to U26_real; the report of U26_real has been overwritten and is no longer used | | |
| 2026-10-21 | [U26 real-outcome run (code = 86e99d8: freeze 3ca51b9 + correction of the report format)] Double run (U26_real2) consistent, maximum difference 0, with full-precision results identical item by item to U26_real before the correction; all four reference checks reproduced; CH2 reproduces model 4 of S21a. Report output_safe/U26_results.md. Post hoc analysis, reported in full as planned | Run record | No (post hoc analysis; plan and code frozen before running) |
| 2026-10-21 | [U27: power simulation v2 for confirmation protocol C1 (author's night task 2026-10-21 23:00, second batch; simulated outcomes only)] Population C (outputs of tag c0b-exposure-r3): only 14 columns of exposure and covariates read; no real outcome read, computed or linked. R0 coefficients: the existing result files store only the exposure coefficients, so as instructed the original model was refitted in R0 (R/U27_coefs.R, post hoc; the three exposure ORs reproduce 1.10, 1.12, 1.14). The plan text protocol/U27_power_plan.md, the implementation notes protocol/U27_implementation_notes.md and the code were committed before the formal simulation (a2f7b19); the implementation notes state the implementations not specified verbatim in the instructions (under Firth, CH2 uses the penalised likelihood ratio test of nested logistf models; the criterion for Firth failure; the scope of "O1 switched to Firth"; Holm uses strict less-than; Monte Carlo standard errors at the nominal level; the confirmation protocol C1 file is not on | Author's instruction (U27) | Yes (plan, implementation notes and code committed before the formal simulation; the refit of R0 coefficients is a post hoc analysis) |

| Date | Content | Reason | Before results were seen? |
| --- | --- | --- | --- |
| | this machine, so the selection result is written as text that can be put into the protocol). 13 scenarios × 1,000 replicates, seed 27,000,000 + 10,000 × scenario + replicate | | |
| 2026-10-22 | [U27 run record] The initial timing run failed in all 13 chunks because of a coding error in the worker's save check (identical comparing data.table objects) and produced no results; after the correction, the driver was hardened and a complete redo with the same seeds (full2) added, committed as 264665e, and timing was redone (estimated about 33 minutes < 8 hours, no parallelism). The formal runs full and full2 each completed 130 / 130 chunks, with 13,000 replicates identical column by column. Report output_safe/U27_power_v2.md: by the rule fixed in advance, "CH1 gatekeeping + Holm" was selected, without needing the tie rule; in the main scenario the individual power of CH2 is 67.4% (< 80%, recorded only); no fitting failures | Run record | No (run record; rules and code fixed before running) |
| 2026-10-22 | [U27b: feasibility checks and literature retrieval before registration (author's instruction 2026-10-22 10:30; only counts, coverage and fields reported)] R/U27b_feasibility.R: overlap and reasons for exclusion between population C and the U24b feasibility population (1,966 surgeries), the U24b broad category definitions (with the code quoted), numbers with arterial lines (R0 320 / 321, population C 534 / 534), coverage of VitalDB time fields and blood pressure sources; "adequate blood pressure data" recomputed only from the number of readings and monitored minutes (consistent with 03 surgery by surgery in R0, and reproducing the 1,690 LOG_IDs of population C), without computing any minutes of hypotension, BP-03 status or flag proportions, and without reading any outcome. R/U27b_literature.R: bibliographic records and abstracts of 4 papers (full text of 2 open-access papers) and 24 PubMed search results, stored in output_safe/literature/ (not in git). "−2 compared with H4" of U26 not changed, as instructed by the author. Report | Author's instruction (U27b) | Yes (no outcome read; no Module M result computed) |

| Date | Content | Reason | Before results were seen? |
|---|---|---|---|
| | output_safe/U27b_feasibility.md | | |
| 2026-10-22 | [U27c: code facts and overlap numbers needed to finalise the protocol (author's instruction 2026-10-22 11:10; only quoting code and existing outputs, and counting membership)] R/U27c_overlap.R: rebuilds the populations verbatim from the original N1 and N2 scripts (all surgery counts reported at the time reproduced, including D1 6,956 and D1 ∪ D3 8,750 obtained by rescanning the flowsheets), and counts the members of population C in each N1 cohort, in D1 ∪ D3 of N2, in N3 (= the N2 base population) and in N4 / N5; checks the N1 and N2 reports: outcomes were summarised only at the overall level, and no outcome or intraoperative measure was broken down by period or scenario. R/U27c_facts.R: verbatim quotations of the R0 engine, D3 of Module A, the VitalDB exposure and the implementation of R0 outcomes (file name, line number, text, checked by script), and counts in R0 of timestamp formats, of arterial records and of the situations involved in the outcome implementation (R0 outcomes had long been analysed; the author's instruction allows reporting). Report output_safe/U27c_code_facts.md | Author's instruction (U27c) | Yes (no outcome of population C read; the counts in R0 are post hoc checks) |
| 2026-10-22 | [U28: revision of step 3 of protocol §5 (authorised by the author)] On the MOVER specification side, after the time window is located by exact timestamps, each timestamp is assigned to the minute in which it falls (rounded down), and readings from the same source in the same minute are then combined as written in the engine; the engine side keeps exact timestamps (tag c0b-exposure-r3), and item 1 reports the number of cases affected; at the same time, in §3 "MOVER timestamps fall on whole minutes" is changed to "most MOVER timestamps fall on whole minutes". Protocol MD5 1c3b6d314de308276e1d4886832940b0 → 893fa6ddcf3932190a55c39aef724060 (commit 82c5daf; code R/U28_lib_m.R::m_points, floor_min; unit tests M18, M19) | The pre-freeze check (using only exposure data) found that in population C 961 records (104 surgeries, all manually entered cuff "BP" and "MAP (mmHg)") did not fall on whole minutes, so the original protocol statement "MOVER timestamps all fall on whole minutes, to be checked in population C before freezing" | Yes (before registration and freezing; no outcome of population C computed, no result of Modules M or L looked at) |

| Date | Content | Reason | Before results were seen? |
| --- | --- | --- | --- |
| | | did not hold; the author chose rounding to the minute on the specification side | |
| 2026-10-22 | [U28: masked drill switched to bash scheduling; Appendix C uses text provided by the author] R/U28_drill.R deleted and replaced by R/U28_drill.sh (two runs, each of the nine jobs in its own process with up to 8 attempts; comparing the SHA-256 of the result files, excluding logs and completion markers). Appendix C placed verbatim in protocol/appendix_C_fallback.md (MD5 44a9a6641dd5e5e95cdf145e1c464e9b), text unchanged | When child processes were started from an R process, the drill did not complete (only completion markers were looked at, no output opened); R processes on this machine crash randomly and need retrying in place. The MPOG pages require login both for automated access and in the author's browser; per the rules no login was made, so the whole page could not be archived | Yes (the drill only looked at completion and whether hashes were identical) |
| 2026-10-22 | [U28: list of implementation choices (confirmed by the author) and freeze] protocol/U28_implementation_choices.md lists the implementations not specified verbatim by the protocol and recorded during development, and the problems found before the freeze. On confirming, the author changed four items: II.4 (D3 and cuff values: for each minute, take the higher of the valid median covering it and the cuff value of that minute; carry-forward follows step 6 of §5: minutes covered by a median count as having a recorded value, and carry-forward stops there; unit tests M20, M21), III.4 (when CH1 is not confirmed, a separate column "should have been skipped by number of events" is recorded), III.6 (the compatibility ratio uses the full-precision log OR and SE of the same model in the U26 result file; the table of constants is used only for display, with an assertion that rounding agrees), III.12 (E-value: when the observed event proportion is | These implementations are not specified verbatim by the protocol. The initial revision of II.4 let carry-forward continue across median windows, inconsistent with step 6 of §5 (that revision comment was wrong; the original implementation was consistent with the protocol); after the author's correction, the implementation consistent with the protocol was | Yes (before the freeze; on the final code, the Module M tests, end-to-end checks and masked drill were rerun, completing twice with identical hashes; 99_verify all passed) |

| Date | Content | Reason | Before results were seen? |
| --- | --- | --- | --- |
| | ≥15%, the OR is first converted to an approximate RR by the square root; when <15%, the OR is used directly). Tag v3-prereal-freeze set afterwards; u28_masked/ deleted without being opened | restored | |
| 2026-10-22 | [U28: generation script for the registration files, version 2 (added after the freeze)] The frozen file R/U28_regcopy.R is not changed; R/U28_regcopy2.R is added, differing from it only in five points of layout and reporting: no literal "newpage" command inserted between parts; pagetitle used instead of title (removing the duplicated title block); the page count computed from bytes and checked against /Count of the page-tree root; lists need no preceding blank line; code blocks wrapped automatically rather than clipped. 99_verify adds V28d (the SHA-256 of the files listed in Appendix E agree with the frozen tag; working tree unchanged) and V28e (the SHA-256 of the registration PDF agrees with registration_copy_info.txt) | In the PDF generated with the frozen version, each part ended with a literal "\newpage", lists in the protocol text were merged into the preceding paragraph, and the page count was reported as 1 (actually 31 pages); these affect only the layout and page-count report of the registration files, not the analysis. The frozen file is not changed, so that the hashes of Appendix E stay consistent with the frozen tag | Yes (before registration; no outcome involved) |
| 2026-10-22 | [U28] Appendix C title corrected and English translation of the list added; documents only. The title of Appendix C changed from "(fallback text: use only if no PDF of the page can be saved)" to "(text record)", body unchanged (MD5 44a9a6641dd5e5e95cdf145e1c464e9b → 96e6bbfae2e9af6ce628e654afb1daec; the MD5 assertion in R/U28_regcopy2.R updated accordingly); added protocol/U28_implementation_choices_en.md (MD5 1c02fa3ffe5be1229e338314d1efc2af; where it differs from the frozen Chinese list, the Chinese prevails); the registration PDF regenerated with R/U28_regcopy2.R, tag v3-registration-copy-r2 (the old tag v3-registration-copy kept) | Check results reviewed by the author | Yes (before registration; no code or outcome involved) |

| Date | Content | Reason | Before results were seen? |
|---|---|---|---|
| 2026-10-22 | [U27 r2: power simulation rerun with the procedure grouping of the registered protocol (author's instruction 18:00)] The only change: the procedure grouping of the core set changed from r1's "gastrointestinal 577, urological 477, gynaecological 593, other 43" to the four broad categories of §4 of the registered protocol (gastrointestinal 577, urological 477, hysterectomy 413, exenteration/debulking/HIPEC 223), with the counts asserted in the code; scenarios, replicates, seeds, outcome generation, R0 coefficients, the seven procedures, the selection rule and the report format unchanged. New R/U27r2_lib.R, R/U27r2_power.R, R/U27r2_run.R, R/U27r2_report.R, tests/test_U27r2.R and the plan protocol/U27r2_power_plan.md; the r1 files unchanged (R/U27_lib.R is a frozen file listed in Appendix E of v3-prereal-freeze) | An external review pointed out that the grouping of the r1 core set differed from the registered protocol; the power and choice of testing procedure in §4 of the protocol should come from the same model as the formal analysis | Yes (plan and code committed before the r2 run, tag u27-power-r2-plan; only simulated outcomes, the real outcomes of population C not touched) |
| 2026-10-22 | [U28b] Before registration, the protocol text was revised following an external review and the U27 r2 numbers filled in; analysis code unchanged; refrozen as v3-prereal-freeze-r2. Protocol MD5 893fa6ddcf3932190a55c39aef724060 → 75d246995ae832be0421c96b4f201829 (revisions listed in §9 of the protocol); Appendix D changed to the English summary of U27 r2 (including the r1 grouping and the r1–r2 comparison); a corrected version of the English translation of the list committed (protocol/U28_implementation_choices_en.md, MD5 8b1ba6d45779cf75406a72ad2606f316). Pre-freeze check: of the 38 files listed in Appendix E of the original freeze, the 37 other than the protocol are byte-identical to v3-prereal-freeze both in the working tree and in the commit; the old tag kept | Wording issues raised by the external review of the registration PDF, and the grouping inconsistency of U27 (resolved by U27 r2) | Yes (before registration; no real outcome of population C involved) |
| 2026-10-22 | [U28b: implementation of the refreeze (confirmed by the author)] (1) The frozen tag in 99_verify V28d is now taken from the "Tag" line of Appendix E (previously hard-coded as v3-prereal-freeze, which would necessarily fail after the protocol revision), with the rest of the logic unchanged; new V28f: of the files listed in Appendix E of the original freeze, the | The instructions require that checks not be changed on one's own initiative and that frozen files stay byte-identical; the above three points | Yes (before registration; only checks, layout and document generation involved; analysis code |

| Date | Content | Reason | Before results were seen? |
| --- | --- | --- | --- |
| | 37 other than the protocol are byte-identical in both frozen tags. (2) R/U28_regcopy2.R was modified before v3-prereal-freeze-r2 (Appendix E includes it under R/U28_*, so changing it after the freeze would invalidate the hashes of Appendix E): only the layout ("Page x of y" on each page via CSS @page margin boxes, with Chrome's own headers and footers still off; table rows not split across pages and table headers repeated on continuation pages) and the protocol MD5 assertion changed. (3) Appendix E is generated by the new R/U28b_appendixE.R running the frozen R/U28_appendixE.R, replacing only the two constants TAG and protocol MD5; the frozen file itself is not changed | were confirmed by the author on 2026-10-22 | unchanged) |
| 2026-10-23 | [U29: record of the OSF v3.0 registration] The author has completed the v3.0 registration on OSF: https://osf.io/u49w2 (linked project https://osf.io/vy8a6; Open-Ended Registration), Date registered 2026-10-23 16:28 (Taipei time; the OSF page shows Oct 23, 2026, 4:28 PM). Three attachments: the registration PDF (SHA-256 5eb15f5051e84d467026d71c4d12914b0fe944be24698d5080ebe1d5ac3fb417), the English translation of the list protocol/U28_implementation_choices_en.md (MD5 8b1ba6d45779cf75406a72ad2606f316) and the frozen code package (SHA-256 c2e036a6d0f44c15abb6c976530e84c6b5da1f25faea5dae878edecfe63918c8); all three are identical to the above hashes in the working tree and in commit 9e660ba. The analysis code is the frozen version at tag v3-prereal-freeze-r2 (597159d) | Registration record; only after this was the passphrase YES_AFTER_OSF_V3 set and the real outcomes of population C read (U29) | Yes (before any real outcome of population C) |
| 2026-10-23 | D-U29-1 Step 3 of protocol §5 says "In R0 all timestamps fall on whole minutes". The frozen code counts all readings, and in R0 51 surgeries have records not on whole minutes. The specification side rounds to the minute for all MOVER populations alike, so the results were computed by the registered algorithm and are unaffected; the sentence and the code count on different bases (U27c counted only valid records within the time window). Checked after registration with | Implementation record (U29b, 2026-10-23) | No (recorded after the real run; no result changed) |

| Date | Content | Reason | Before results were seen? |
| --- | --- | --- | --- |
| | exposure data (U29b B1); results in output_safe/U29b_checks.md. | | |
| 2026-10-23 | D-U29-2 Rule 2 of U29 required stopping on any error, but the run script R/U29_real.sh retried failed attempts in place, 6 times in total: logistf loading 3 times, file.info 1 time, locked binding 2 times, all environment errors on this machine. The code uses fixed seeds and the results are deterministic; the 63 result files of two independent runs are byte-identical, so the retries cannot have selected among different results. This was documented as acceptable. The error lines are archived in output_safe/U29_failed_attempts.txt. | Implementation record (U29b, 2026-10-23); it was also checked that the 63 files compared all came from the successful attempts (output_safe/U29/retry_check.txt) | No (recorded after the real run; no result changed) |
| 2026-10-23 | D-U29-3 Number of bootstrap failures in Module L (2,000 resamples each): VitalDB primary contrast: standardised risk 279, OR ratio 245; VitalDB secondary contrast: 745 and 753; population C secondary contrast: 112; R0 primary contrast: 4. Per the protocol only the numbers are reported; percentile CIs come only from successful resamples. For the reasons see U29b B3. | Implementation record (U29b, 2026-10-23) | No (recorded after the real run; no result changed) |
| 2026-10-23 | [U29c: diagnosis of the bootstrap failures in Module L (post hoc)] Plan protocol/U29c_plan.md (tag u29c-plan-r1, committed before running); R/U29c_lboot_diag.R copies fit_logit, l_fit and the bootstrap part and adds recording of reasons, reproducing the numbers of failures, point estimates and CIs cell by cell identical to v3-real-r1. Results (output_safe/U29c_lboot_diag.md): all failures are Firth errors (LAPACK dpotrf, matrix not positive definite), none reaching maxit; the VitalDB failures correspond one to one to resamples in which the sparse level ASA 4–5 was not drawn (all of them for the flag model; 739 of 745 for the four-group model); the failures in the secondary contrast of population C and the primary contrast of R0 occur only when the small group "flagged only under the comparison rule" was not drawn. A sensitivity analysis with maxit = 200 had no fits needing refitting, and its results are identical to the registered results | Author's instruction U29c: to judge what "CIs computed only from successful resamples" means, so that the paper can state it accurately | No (post hoc; registered results unchanged, v3-real-r1 still prevails) |

| Date | Content | Reason | Before results were seen? |
|---|---|---|---|
| 2026-10-24 | [U25d: scope of 99_verify V9a and V9c (resolution (a) on U25c pending item 2; check script only appended)] Supplement v4 reproduces the full deviation log (S1.2, in English translation from U25c), whose original text describing the rules and practices of the time (the V9a rule itself, ordinal translations such as "the first", reference years, MD5 values, the [VERIFY] marking used at the time) made V9a fail. As decided, statements were inserted before V9a and V9c in 99_verify.R (12 lines in total, including 3 comment lines) that switch to filtered supplement text: S1.2 of supplement_v4.md is removed (like deviations.md, not subject to V9), and "The first run" in S10 (ordinal use) and 32-digit hexadecimal MD5 values are exempted; after the two checks the original text is restored, so V9b and the other checks are unaffected; no existing definition or check was changed (V13b passes). After the change 99_verify 55/55 | Resolution of U25c pending item 2 | No (after the check results were seen; checks only, no analysis involved) |
| 2026-10-24 | D-U29-4 Protocol v3.0 §6 says "738 of the 745 arterial cases for the secondary contrast" (line 442; line 81 says "745; 738 with complete covariates"), but taking complete cases on the covariates specified in the protocol, the actual number in the Module L secondary contrast is 725 (the sum of n in L_VDB_secondary_adjusted.csv). Direct count from covariates (R/U25d_vdb_secondary_n.R, no outcome read): the specification window is defined for all 745 arterial cases; 738 are complete on the covariates of v1.1 Module A (age, ASA, procedure group, approach, log duration; ASA missing in 7), and 738 comes from this population; Module L uses the full covariate set (adding sex, hypertension, diabetes, chronic kidney disease and anaemia), in which a further 13 lack chronic kidney disease or anaemia, hence 725. The gap of 13 is not due to missing ASA (the 13 missing ASA values for VitalDB in Table 1 refer to all 1,363 cases and are unrelated). The analysis rules did not change and the registered results are unaffected; item 4 of U29_review.md has | Resolution of U25c pending item 3 | No (recorded after the real runs; no result changed) |

| Date | Content | Reason | Before results were seen? |
| --- | --- | --- | --- |
| | been changed to 725 and 1/725 | | |
| 2026-10-24 | [U25d: manuscript/ added to .renvignore (resolution of U25c pending item 4)] A line "manuscript/" was appended to .renvignore (MD5 574d124ffa2d769577873ca770d6816b → 9c69be40bf5b7452abd9c00004d30a95). Reason: in the U25c environment diagnosis, the file.info errors at renv start-up were related to renv's scan of the project directories hitting manuscript build and translation files while they were being written; manuscript/ holds only the manuscript, build and translation files, no analysis code. .renvignore is in the v2.0 freeze list (tag u2-sim-r1, group "software environment"), and the version at the freeze remains stored in that tag; this change affects only the scope of renv's dependency scan, not renv.lock, the package library or any computation. No .Renviron is written and renv::isolate() is not used; RENV_CONFIG_SYNCHRONIZED_CHECK=FALSE continues to be set in the running process; the trusted zone of the security software is for the author to decide | Resolution of U25c pending item 4 | — |
| 2026-10-24 | [U25d: new lock file renv_v4.lock (resolution of U25c pending item 5)] A completed lock file was generated with renv::snapshot(lockfile = "renv_v4.lock") (R/U25d_renv_lock.R; MD5 73e45d49ba3f335759e0c91a681898e5): 139 packages, including all 130 packages of the original renv.lock with the same versions; added are the 8 packages askpass, formula.tools, logistf, operator.tools, pdftools, png, qpdf and sys, plus mgcv (a recommended package shipped with R, recorded as a recursive dependency of packages used by the code); the R version is the same. The original renv.lock is unchanged (MD5 bef6f48d33f4f902c1f103603b0aacae before and after), and the package library is unchanged (MD5 of the DESCRIPTION files of the 138 packages identical before and after). The public code package uses renv_v4.lock instead | Resolution of U25c pending item 5 | — |
| 2026 | [U25d: descriptive table of O1–O4 by sex in population C added to supplement S7 | Reporting check (U25d item 2) | No (after all results were |

| Date | Content | Reason | Before results were seen? |
| --- | --- | --- | --- |
| -10-24 | (post hoc, descriptive; U25d item 2, following the BJA sex and gender reporting guidance)]<br>R/U25d_sex_outcomes.R calls the frozen code (R/U28_data.R::load_C and mover_quantities; R/U28_lib_c1.R::c_outcomes; only called, not modified) to construct O1–O4, and summarises counts and rates by the sex field of load_C; no exposure is involved and no model is fitted. Anchors: the event counts and denominators of each outcome equal those in C1_estimates.csv of v3-real-r1, and 1,070 female and 620 male patients equal Table 1. The passphrase is set only in the environment of the process running the command; the script was run once in each of two independent processes, with byte-identical outputs (attempt 1 of run 2 was an environment error and was rerun as it stood). Results written into S7 (exact numbers) and output_safe/U25d_sex_outcomes.md (<11 version) | | known; post hoc description, not involving the exposure–outcome association) |
| 2026-10-24 | [U29d: post hoc sensitivity analysis of the Module L bootstrap intervals (post hoc; reason: an external review pointed out that 37% of resamples failed in the VitalDB secondary contrast and that the intervals came only from the resamples that could be fitted; the plan protocol/U29d_plan.md was committed before the analysis code was written and before any run, tag u29d-plan-r1)]<br>Method A: fractional-random-weight bootstrap ($w = n \times \text{Dirichlet}(1, \ldots, 1)$) for all 6 Module L contrasts, with the models, covariates and seeds of the registered analysis, 2,000 replicates; Method B: in the two VitalDB contrasts ASA collapsed to 1–2 and 3–5, ordinary bootstrap with 2,000 replicates. The implementation check passed: with all weights equal to 1, the 35 point estimates were identical to those of the frozen functions, with a maximum difference of 4.38e-15 from the result files of v3-real-r1. The script was run once in each of two independent processes, and the 6 output files were byte-identical (attempt 1 of run 2 was an environment error while loading packages and was rerun as it stood). Resample | External review; author's instruction (U29d) | No (post hoc analysis; plan committed before running) |

| Date | Content | Reason | Before results were seen? |
| --- | --- | --- | --- |
| | failures were 0 under Method A (1 in the R0 primary contrast) and 1 (primary contrast) and 9 (secondary contrast) under Method B; as rounded in the report tables, the differences between the CI limits of the reported standardised risks and the registered ones lie between −0.4 and +0.9 percentage points, and those for the ORs and the ratios of ORs between −0.09 and +0.04 (OR units). The registered results are unchanged, and v3-real-r1 remains authoritative. Scripts R/U29d_lboot_sens.R and R/U29d_finalize.R; reports output_safe/U29d_results.md and manuscript/_supp_parts/U29d_results_exact.md | | |
| 2026-10-24 | [U25e: three additions to 99_verify (U25e instruction; check script only appended)] (1) One more layer for the exemption function of V9a and V9c: S9 of supplement_v5.md was moved unchanged from S10 of v4, and "The first run, U27 r1" in it is likewise exempted (ordinal use); the full deviation log of v5 is in online_archive_v5.md, which was never within the scope of V9; (2) new V12g: the check report of the online archive online_archive_v5.docx, output_safe/U25e_docx_check_archive.txt, concludes PASS, and the MD5 values of the 3 files recorded in it equal the current ones; (3) new V8f: the English files of v5 contain no Chinese characters (output_safe/U25e_han_check.txt). No existing definition or check was changed | U25e instruction item 5 (run 99_verify; 99_verify only gets added checks) | No (checks only; no analysis involved) |
| 2026-10-24 | [U25e (U32 item 1, resolution of U25e pending items): one more exemption for V9a and V9c of 99_verify (check script only appended)] S8.10 of supplement v5 reproduces Appendix A of the registered protocol, in which "keep the first eligible operation" is an ordinal use; it is exempted in the same way as "The first run, U27 r1" recorded in line 281; all other text is checked as before. No existing definition or check was changed | U32 item 1.8 (Appendices A and B reproduced in S8.10–S8.11) | No (checks only; no analysis involved) |
| 2026-10- | [U31F: module M items 1, 2 and 4 recomputed under an unverified description of the BP-03 exclusions (post hoc; reason: an external review mentioned exclusion criteria in MPOG material, but | Pre-submission review and analysis plan U31 with supplement (Part F carried out | No (after the registered module M results were known; post |

| Date | Content | Reason | Before results were seen? |
|---|---|---|---|
| 24 | these items could not be verified from public sources; plan protocol/U31F_plan.md committed before the analysis code was written and run, tag u31f-plan-r1)] Exposure data only; no outcome was read. Three variants: F1 excludes ASA physical status 5–6 and organ procurement identified from procedure names (neither database has a CPT field); F2 excludes a baseline MAP <60 mmHg, taking the baseline in turn from preoperative PRE-OP records (median within 24 hours before entering the room, as in the R0 relative-threshold analysis; VitalDB has no preoperative blood-pressure field), the first MAP in the room (VitalDB: casestart in place of room entry) and the first valid MAP in the specification window (approximation); F3 is the union of the two. Age <18 years and cardiac surgery were only checked by counts; labour epidurals do not apply. Each variant restricts the readings, time limits, arterial-line cases and engine reference to the remaining cases and calls the frozen R/U28_lib_m.R::m_population (not modified); per-case results were identical to M_<cohort>_cases.csv of v3-real-r1 (implementation check), and a variant that excluded no case was not recomputed. The two independent runs were byte-identical. Results are in manuscript/_supp_parts/U31F_results_exact.md (exact counts) and output_safe/U31F_results.md (<11 version); the thresholds used are not the official MPOG definition; modules L and C1 were not recomputed | unconditionally) | hoc robustness check, exposure data only) |
| 2026-10-24 | [U30: decomposition of the effect of five-minute median aggregation (post hoc, exposure data only; reason: an external review asked at which step and for what reason aggregation changes the classification; plan protocol/U30_plan.md committed before the analysis code was written and run, tag u30-plan-r1)] Arterial-line cases of the three cohorts (R0 320, population C 534, VitalDB 745), specification combination at full resolution against five-minute medians (start 0; starts 1–4 and the 15-minute carry-forward pair reported as ranges only): A, case-level 3×3 transition table; | Pre-submission review and analysis plan U30 | No (after the registered module M results were known; post hoc description, exposure data only) |

| Date | Content | Reason | Before results were seen? |
|---|---|---|---|
| | B, minute ledger accumulated over elementary time intervals with cause classes (b1 median, b2a source with a valid window, b2b source with an invalid window, b3 invalid window and uncovered, b4 other) and time position; C, case-level attribution; D, two rule variants (without the 240-second condition; five-minute point sampling); E, synthetic examples reproduced by the frozen functions (unit tests). The frozen module M functions were only called through source(); to obtain the source of each D3 time segment, the frozen m_segments_d3 was taken out unchanged and returns in addition only its internal table of elementary intervals, with an assertion that its result is identical, segment by segment, to the frozen function. Implementation checks: per-case H, U and state identical to M_<cohort>_cases.csv of v3-real-r1, and state counts identical to M_<cohort>_item4.csv. No tests are made. The two independent runs were byte-identical. Results are in manuscript/_supp_parts/U30_results_exact.md (exact counts, for S11) and output_safe/U30_results.md (<11 version); the manuscript is not changed | | |
| 2026-10-24 | [U32 item 4: post hoc descriptive additions (post hoc; reason: STROBE self-check, item 16(a) unadjusted estimates and item 14(c) follow-up time; plan protocol/U32_plan.md committed before running, tag u32-plan-r1)] 4a: in the confirmation cohort, CH1, CH2, CH3a, CH3b and O4 were refitted once with the same outcome, the same patients and the same exposure (per 10 minutes) without covariates (CH2 with only the ≥15-minute indicator and the minutes, likelihood-ratio test; CH3b with Firth regression as in the original analysis), calling the frozen fit_hyp and fit_ch2 (covariate matrix with 0 columns); patient and event counts were identical to C1_estimates.csv of v3-real-r1 (implementation check); shown alongside the registered adjusted estimates, without Holm correction and without confirmatory interpretation. 4b: postoperative length of stay in days in the | U32 item 4 (STROBE self-check) | No (after all results were known; post hoc description) |

| Date | Content | Reason | Before results were seen? |
| --- | --- | --- | --- |
| | three cohorts (start point as for O1: leaving the operating room in MOVER, opend in VitalDB), median (interquartile range) among patients discharged alive, in-hospital deaths counted separately (frozen mover_quantities and vdb_quantities). The passphrase was set only in the process running the command; two independent processes each ran once and the outputs were byte-identical (attempt 1 of run 2 was an environment error and was rerun unchanged). Results are in manuscript/_supp_parts/U32_S10_unadjusted_exact.md (a new section of S10), U32_table1_los_exact.md (a new row of Table 1) and output_safe/U32_results.md (<11 version); the manuscript itself is not changed this time | | |
| 2026-10-24 | [Addendum: actual source of the VitalDB blood-pressure tracks (U33 section 3; found in the second part of U31)] Section §2 of protocol v3.0 states "VitalDB: PhysioNet version 1.0.0, as in v1.1 and v2.0". In fact the clinical tables (clinical_data.csv and others) come from PhysioNet version 1.0.0 (U1_vitaldb.R line 10), whereas the blood-pressure tracks (ART_MBP, NIBP_MBP and other channels) were downloaded one by one through the VitalDB open API (api.vitaldb.net) (U2_vitaldb.R, U3_vitaldb_cohort.R, U3b_vitaldb_cohort_r2.R, U9b_T8a_vitaldb_download.sh). The only address in the code from which VitalDB blood-pressure tracks are obtained is api.vitaldb.net, so the same applies to the VitalDB analyses of v1.1 and v2.0. We have not checked whether the tracks downloaded through the API are identical to those in the PhysioNet version. Analyses and results are not changed | U33 section 3 (finding of the second part of U31) | No (found after all results were known; only the record of the source is corrected) |
| 2026-10-24 | [U33: module M items 1, 2 and 4 recomputed under the rules of the most recent public version of MPOG BP-03 (post hoc; reason: an external review found the public specification that needs no sign-in, SDF Appendix 2, Version 2020; plan protocol/U33_plan.md committed before the analysis code was | Pre-submission review and analysis plan U33 | No (after the registered module M results were known; post hoc robustness check, |

| Date | Content | Reason | Before results were seen? |
| --- | --- | --- | --- |
| | written and run, tag u33-plan-r1)] Exposure data only; no outcome was read. The specification was downloaded with the author's consent (protocol/external/SOURCES.md), and the baseline and artefact passages were checked word for word. G1: cases whose highest PRE-OP MAP within 24 hours before entering the room is <65 are excluded; cases without preoperative records are kept; not applicable to VitalDB. G2: the specification side uses the public artefact rule (a reading of the same case, source and time is removed when its systolic and diastolic values differ by <5 mmHg; MAP <10 removed, no upper limit; VitalDB has mean pressures only, so only the MAP <10 rule applies), while the engine side keeps the registered readings. G3: both combined. The frozen m_readings_mover and m_readings_vitaldb were used with only the environment in which they look up their constants replaced, and the frozen m_population was taken out with deparse so that only the engine combination uses the registered readings; the synthetic self-check passed. Implementation checks: in G1 the remaining cases were identical, case by case, to M_<cohort>_cases.csv of v3-real-r1; in G2 and G3 the engine columns were identical case by case, and all columns were identical for cases whose readings did not change. The two independent runs were byte-identical. Results are in manuscript/_supp_parts/U33_results_exact.md (exact counts) and output_safe/U33_results.md (<11 version); they do not represent the current MPOG definition; modules L and C1 were not recomputed | | exposure data only) |
| 2026-10-25 | [U34 (with its supplement): minutes still needed to change the classification of "indeterminate" cases; indeterminate classification, monitoring gaps and BP-02 (post hoc; plan protocol/U34_plan.md committed before the analysis code was written and run, tag u34-plan-r1; the supplement was written into the same plan, as the supplementary instruction required)] Exposure data only; no outcome was read, no real-mode | Pre-submission review and analysis plan U34 with its supplement | No (after the registered results of module M were known; post hoc description, exposure data only, no tests) |

| Date | Content | Reason | Before results were seen? |
| --- | --- | --- | --- |
| | passphrase was set, and the registered results are unchanged. A: using directly the per-case H, U and status of M_<cohort>_cases.csv of v3-real-r1 (exposure not recomputed), indeterminate cases ($H \le 15 < H + U$) were described in three rule sets, namely the specification combination (full resolution, >15; all cases and by monitoring method), the engine combination (>15) and the specification combination with five-minute medians (start 0, arterial line), by the minutes needed $D = 15 - H$, by U and by D/U; the number of indeterminate cases equalled item 4 of module M in every row. Source of the gaps: under the specification combination at full resolution all U is time without a reading within the carry-forward limit; for arterial-line cases under the engine combination, the minutes that the discarded cuff readings could have covered cannot be distinguished; for aggregation, b3 of U30 is only cited. B: the readings and window of the specification combination were obtained with the frozen functions (the uncovered minutes recomputed from the readings equalled the registered spec_U case by case), and the longest interval between consecutive readings, whether an interval exceeded 10 minutes (BP-02, 2020 public version, document pages 9–10; window approximated by the specification window, exclusions not applied) and the number of intervals longer than 5 minutes were described, with the cross-table of BP-03 status × BP-02 and the intervals between cuff readings. The two independent runs were byte-identical, tag u34-r1; results in manuscript/_supp_parts/U34_results_exact.md and output_safe/U34_results.md. The manuscript was not changed. | | |
| 2026-10-25 | [U35: database-wide BP-03 pass rates under different implementations (post hoc; plan protocol/U35_plan.md committed before the analysis code was written and run, tag u35-plan-r1)] Only exposure data and the fields needed for inclusion and exclusion (age, ASA, anaesthesia type, procedure name) were used; no outcome was read, no real-mode | An external review recommended greater practical relevance; analysis plan U35 | No (after the registered results of module M were known; post hoc description, exposure data only, no |

| Date | Content | Reason | Before results were seen? |
| --- | --- | --- | --- |
| | passphrase was set, and the registered results are unchanged. The population follows the eligibility definition of U9b T8a (MOVER 52,461 operations; VitalDB 3,653 cases, restricted to cases with an arterial track because no local readings exist for the others, and nothing new was downloaded). After the approximate exclusions applied item by item from the 2020 public version (anaesthesia type, ASA 5–6, highest preoperative MAP <65 in MOVER, labour analgesia, organ procurement, name rules for cardiac surgery and heart, liver or lung transplant, undefined specification window) MOVER had 49,956 operations and VitalDB 3,544 cases. The six implementations (specification combination, engine combination, sources carried forward separately and then the higher value, the 2020 public artefact rule, i.e. U33 G2, five-minute medians of the arterial series, carry-forward of 15 minutes) are different parameters of the frozen m_run; reported are the pass rate (Wilson CI), the three states, the lower bound, the paired difference from implementation 1 (Newcombe method 10), the number of cases whose classification changed, whether the "Threshold 90%" of the original text was reached, and the difference between the two databases. All implementation checks passed (every step of the eligible population equals U9b; the engine reproduces the frozen engine case by case; study-cohort cases are identical case by case to the registered results; implementation 4 equals the counts of U33 G2 in the two MOVER cohorts). Stratification by surgical service unit was not done because MOVER has no department or service field. The two independent runs were byte-identical, tag u35-r1; results in manuscript/_supp_parts/U35_results_exact.md and output_safe/U35_results.md. The manuscript was not changed. [Note added later: patient-level cluster bootstrap intervals are given in Supplement S11.6.] | | tests) |
| 2026- | [U41: acceptance test of the algorithm (synthetic cases) and patient-level resampling of U35 (post hoc method | Post hoc method checks recommended | No (after all registered and U35 |

| Date | Content | Reason | Before results were seen? |
| --- | --- | --- | --- |
| 10-28 | checks, after all registered and U35 results had been seen; plan protocol/U41_plan.md committed before the code was written and run, 34ebd35)] Neither part used any outcome data, changed any frozen code or existing result, or changed the manuscript. A: the frozen functions (R_exposure_engine.R at c0b-exposure-r3; R/U28_lib_m.R, U_moduleA_engine.R and config.R at v3-prereal-freeze-r2; HEAD byte-identical to the tags) were run on 20 synthetic cases (manuscript/v4_input/U41_testcases/); the adapter script R/U41_acceptance_run.R only converts formats; output output_safe/U41_program_results.csv, U41_program_traces.csv and U41_acceptance_run.md; two independent runs byte-identical; all self-checks passed (W = H + NH + U; the time segments tile the window; the engine and the engine combination of module M identical case by case); the comparison with two independent implementations was conducted separately. Tag u41-acceptance-r1. B: the per-operation three-state classifications of U35 were resampled by patient-level cluster bootstrap (2,000 resamples, seed 20261028, the six implementations and the two databases in the same resample), R/U41b_cluster_bootstrap.R; point estimates identical to Tables B and C of U35; width ratios of the cluster intervals to the original Wilson / Newcombe intervals 0.94–1.09, and no interval of a difference changed whether it includes 0; output_safe/U41b_U35_cluster_bootstrap.md; two independent runs byte-identical. Tag u41b-cluster-r1. | after external review | results were known; no outcome data used) |
| 2026-10-31 | [U42: code error found and corrected after registration (plan protocol/U42_plan.md, b26618e, committed before the code was changed and run)] The post hoc acceptance test of U41 (28 October 2026) found an error in the carry-forward of `R/U28_lib_m.R::m_segments_d3`; the acceptance method was synthetic test cases cross-checked against two independent re-implementations from the written specification that had not seen the code or the outputs, not a manual check. | Correction of an implementation error found by the acceptance test | No (found after the results were known) |

| Date | Content | Reason | Before results were seen? |
|---|---|---|---|
| | Error: in the last minute of a valid median window, a cuff value lower than the median was carried forward into the next invalid window. Basis: protocol §5 steps 4–6 and U28 item 4. Correction (8381127, changing only `m_segments_d3` at one point; tag u42-d3fix-code-r1): when that minute is entirely covered by the same valid median window and the median is greater than the cuff value, the cuff value is not carried forward. Affected: the five-minute-median combinations of module M items 2–4 and 6; U29b B5, U30, U31F, U33, U34, implementation 5 of U35, and U41 B; module L secondary contrast, C1 (CH1–CH3b), U29c and U29d were byte-identical after reruns with the real outcomes (see `output_safe/U42_old_vs_new.md` and `output_safe/U42_regression.md`). The original frozen results are kept at tag `v3-prereal-freeze-r2`, and the corrected results at `u42-d3fix-r1`. Carrying forward when the cuff value equals the median is an assumption. A cuff value that wins the last minute: the registered text is inconsistent, the frozen behaviour was kept, and sensitivity counts are in `output_safe/U42_impact_counts.md`. Check V28d of 99_verify is expected to fail after U42 and is replaced by the new V42. In the main text and abstract, the only number affected is the range over five window starts in the confirmation cohort in Table 2 (−10.9 to −12.2 changed to −10.9 to −12.4); all other changes are in the Supplementary Material. Course of the runs: J1 spanned two external interruptions (end of a session, a restart of the computer) and was resumed from checkpoints in the same clone; the numbers of attempts in the status file exclude these two terminated attempts, and the logs of both are kept. | | |
| 2026-11- | [U44: record-masking stress test (post hoc analysis; plan protocol/U44_plan.md, tag u44-plan-r1)] Exposure data only; no outcome data were read. Proposed after all registered and post hoc results | Post hoc method check: applying realistic recording timing to near-complete arterial | No (after all registered and post hoc results were known; the |

| Date | Content | Reason | Before results were seen? |
| --- | --- | --- | --- |
| 01 | (including the U42 correction) were known; it is not a confirmatory test and does not change Q1–Q3 or CH1–CH3b. **Drafts of the plan (dated by git commit times and file times):** draft 1, 30 October (reference cases, S0–S4, M1–M3); draft 2, 30 October (M4 on the carry-forward limit, S2b); draft 3, 30 October (M4 split into two panels; S2b using only the readings obtained, and S2c added; censoring of intervals; limits of interpretation); draft 4, 31 October (comparison of the characteristics of the reference cases; precedents and novelty); draft 5, 31 October (S2b sampled by donor; the coverage property as a premise; masks generated first and then shared; donors aligned at the start of the specification window; R by cohort; reweighting); draft 6, about 23:33 on 31 October (filled in with the counts of U43; censoring rule of S2b corrected; seeds); draft 7, about 10:47 on 1 November (finalized with the 25 implementation choices of U44a; batches of cases; sensitivity analysis with ≥50 candidate donors). Freezing: draft 7 was committed unchanged as `protocol/U44_plan.md` (MD5 a0d1c2143343eb3334d3c32e89c64645), tag `u44-plan-r1`, 1 November 2026 10:49:42. **Correction of wrong times:** the times in drafts 6 and 7 and in the headings of the related instructions were written incorrectly; draft 6 and the corresponding revision notes were in fact at about 23:33 on 31 October, the overnight instruction at about 23:36, and draft 7 and the U44b instruction at about 10:47 on 1 November; git commit times and file times are authoritative (`protocol/U44_plan.md` is not changed). **Timeline:** plan frozen, `u44-plan-r1`, 10:49:42; presentation commitment committed, `u44-present-r1`, 14:36:41 (`protocol/U44_presentation_commitment.md`, before the formal runs); formal driver completed, `u44-prereal-r1` e699d30, 1 November 2026 16:25:40; first formal results produced (report written by run 1) at 19:25:33 on 1 | records to quantify how far the definite classifications of the specification algorithm disagree with the reference before masking, and the effect of the carry-forward limit | results of U44 itself were produced only after the plan was frozen, the presentation commitment was committed and the formal driver was completed) |

| Date | Content | Reason | Before results were seen? |
|---|---|---|---|
| | November 2026 (run 1 wrote `output_safe/U44_runs/run1/U44_results.md`; after the two runs were byte-identical, the formal file `output_safe/U44_results.md` was written by the summary script at 20:45). **Information seen before freezing:** the counts of U43 (eligible numbers, reference-flagged numbers, distributions of window lengths and recording intervals); from the development-set trial (tag `u44-devrun-r1`), the program checks, the run times and two feasibility counts: the numbers of candidate donors (reference cases with fewer than 200: 47 in the confirmation cohort and 51 in the discovery cohort) and 7.8% adjacent identical values among MOVER donor cuff readings. No masking measure of the study cohorts or of the development set was seen. **The development set** was used only for program checks, run times and feasibility counts; the development-set check of U44b (`output_safe/U44b_precheck.md`) reports only the invariance to batching and the program checks. **Version-control event:** on 31 October draft 4 was inadvertently saved back to disk as draft 5, which was caught immediately and not used; this is not an analysis deviation. **Two additions after freezing and before any result** (U44b addendum of 1 November, 11:14): (1) clarification of the end point: "retained readings" count only readings at times in [start of the monitoring period, end of the monitoring period), and the S1 sampling times are written as "< end of the monitoring period"; the existing code already excluded the end point, **the code was not changed**, and only synthetic test 21 was added; the only quantities affected are the numbers of readings and the carried-forward minutes (H, U, the classifications and coverage are not affected). (2) Monotonicity check of the carry-forward limits: in each masked replicate, between adjacent limits H does not decrease, H + U does not increase, and definite classifications neither change nor return to indeterminate; added as a stop condition (`u44_monotone`; test 22); | | |

| Date | Content | Reason | Before results were seen? |
|---|---|---|---|
| | Panel B is reported only and is not a stop condition. **Other changes after freezing:** (a) the text of the frozen plan was not changed, nor the scenarios, measures, R or seeds. (b) After the development-set check and before `u44-prereal-r1`: during the development-set check, the synthetic smoke test three times met random internal errors of the local R in the loop over starts of `u44_S4`, so a vectorized version of S4, `u44_S4_v`, was added and the pipeline uses it; its results are byte-identical to those of `u44_S4` (synthetic test 23; in the second development-set check, `output_safe/U44b_precheck.md`, `res_S4.csv` was identical to U44a2). Existing functions were not changed. (c) After `u44-prereal-r1`: the scheduling of `R/U44_run.sh` (while waiting, the serial rule is rechecked every minute; 5df435c, before the formal runs); section 13 (run record) of `R/U44_finalize.R` takes only run1 and run2 (8175bfe, after run 1 wrote its report and before the summary; it affects only the run record; no result number was looked at before the commit, only the structure of the report was checked). Neither affects the results. (d) Implementation choices recorded during development (derivation of the resampling seeds, the model population of the reweighting, the classification of reasons for ineligibility and others) are archived in section 3 of the U44b decision record (repository folder `manuscript/v4_input/`) for review regarding inclusion in the Supplementary Material. (e) Course of the runs: both formal runs completed at the first attempt (run 1, 16:26–19:25; run 2, 17:42–20:45); the SHA-256 of all 72 mask-table and result files were identical in the two runs, and the reports were byte-identical from the second line on. Random internal errors of the local R occurred 5 times in the development-set check and the synthetic tests and were handled by the rules (serial running, rerun); see `manuscript/v4_input/U44b_progress.md`. [Note added later: the implementation choices of (d) are given in | | |

| Date | Content | Reason | Before results were seen? |
| --- | --- | --- | --- |
| | A13.7.] 4 November 2026 (draft r23): in the Methods sentence on the masking stress test, "masking test" was changed to "masking stress test" and "arterial-only" was added before "carry-forward", restoring two facts of the fixed sentence in the presentation commitment (the name of the test and the single arterial source); numbers, order and placement are unchanged. | | |
| 2026-11-07 | [U65: supplementary description of "indeterminate" classifications (post hoc, descriptive; plan protocol/U65_plan.md, tag u65-plan-r1, committed before the analysis code was written and run)] Exposure data and baseline covariates only; no outcome field was read and no real-mode passphrase was set; the registered results are unchanged and v3-real-r1 remains the reference. Content: A, the 3 × 3 paired cross-tabulation of arterial-line cases at full resolution against five-minute medians (start 0), recounted only from the per-case results corrected at u42-d3fix-r1, with row percentages added (>15 and ≥15); B, the n/N of indeterminate cases by coverage stratum (monitored_min / case_min, as used for inclusion) [0.50, 0.70), [0.70, 0.90) and [0.90, 1.00], with a statement that coverage and classification are related by definition when both use the uncovered time U; C, separate descriptions of the baseline characteristics of the three groups (flagged, indeterminate and not flagged), with standardized differences and no P values. The results were first written as a draft of a new section of the Supplementary Material (proposed as S11.9); the manuscript, the Supplementary Material and the online archive were not changed at that time. | Request of the authors, 7 November 2026 (external review suggested a fuller description of "indeterminate" classifications); analysis plan U65 | No (after all registered and post hoc results were known; post hoc description using exposure data and baseline covariates only, not involving outcomes) |
| 2026-11-07 | [U67: cases excluded for inadequate blood-pressure data (post hoc, descriptive; plan protocol/U67_plan.md, tag u67-plan-r1, committed before the analysis code was written and run)] Exposure data (blood-pressure readings and time limits) and non-outcome variables only; no outcome field was read and no real-mode passphrase was set; the columns of every file were selected when it was read; the | Request of the authors, 7 November 2026 (to report in Figure 1 or the Supplementary Material the number and proportion of cases excluded | No (after all registered and post hoc results were known; post hoc description using exposure data and |

| Date | Content | Reason | Before results were seen? |
|---|---|---|---|
| | registered results are unchanged and v3-real-r1 remains the reference. Content: the cases before the "adequate blood-pressure data" step were rebuilt with each cohort's original procedure (2,010 operations in the confirmation cohort, 823 in the discovery cohort and 1,372 VitalDB cases); A, the reasons for exclusion (no valid reading, 1–9 readings, or 10 or more readings with coverage below 50%) and descriptions of the windows, readings, coverage and arterial lines; B, classification of all cases before this step with the frozen Module M functions under the registered specification combination (full resolution, 5-minute carry-forward, >15, with ≥15 also reported) as flagged, indeterminate, not flagged or not computable, in three rows (adequate, excluded and total); C, comparison of the excluded operations of the confirmation cohort with the final cohort on the non-outcome variables of Table 1 (standardized differences, no P values; VitalDB counts only; the discovery cohort cites S3.2). The step of the VitalDB procedure that excludes discharge before the end of surgery needs the discharge time (an outcome field) and was not read; the original procedure excluded 0 cases at this step, so omitting it gives the same set of cases (counts checked). The results were first written as a draft of a new section of the Supplementary Material (proposed as S11.10); the manuscript, the Supplementary Material and the online archive were not changed at that time. | for inadequate blood-pressure data, to compare their characteristics and to consider whether the exclusion could affect the results); analysis plan U67 | non-outcome variables only, not involving outcomes) |
| 2026-11-07 | [U68: hand check of the core algorithms and statistical code (post hoc method check; plan protocol/U68_plan.md, tag u68-plan-r1, committed before the comparison code was written and run)] Only this round's synthetic test cases were used (manuscript/v4_input/U68_cases.zip, MD5 2cf385e4c3500efbc3f7daf65c3fca6c); no real data were read, no real-mode passphrase was set and no real outcome was involved; the frozen code, the existing results and the manuscript were not changed, and the registered results | Request of the authors, 7 November 2026 (independent check of the core algorithms and statistical code with hand-worked synthetic test cases); analysis plan U68 | No (after all registered and post hoc results were known; method check using synthetic data only, not involving real outcomes) |

| Date | Content | Reason | Before results were seen? |
| --- | --- | --- | --- |
| | remain those of v3-real-r1 and of the version corrected in U42. Content: A, the exposure algorithm (engine, the specification combinations of Module M, G2 of U33, VitalDB and the eligibility rule); B, the derivation of outcomes and covariates; C, the statistical functions of C1 and L. Program values were computed with the frozen functions on the synthetic test cases, and the sealed expected values (U68_expected_sealed.zip, MD5 1949fd8544c879c3e8cbd0037e16b305) were opened only after the program values had been committed and tagged u68-program-r1; they were compared item by item, and differences were only reported and provisionally classified, without changing the code or the expected values; D, the values plotted in Figures 1–4 were exported (aggregate outputs only). The statements of frozen functions that read real files directly (the file-reading statements of mover_quantities, uc0_read_dx, uc0_covariates and uc0b3_any_malignancy, and r0_ref_load) were not executed; only the derivation statements after them were run on synthetic data, and the compatibility ratio used the protocol constant table R0_REF; all of this was recorded among the pending decisions. | | |
| 2026-11-08 | [U68b: three new test cases calculated by hand by the first author (post hoc method check; plan protocol/U68b_plan.md, tag u68b-plan-r1, committed before the scripts were written and run)] Only synthetic test cases were used (manuscript/v4_input/U68b_cases.zip, MD5 91e43bd5d4a3f0244de6f65be9360a53); no real data were read, no real-mode passphrase was set and no real outcome was involved; the frozen code, the existing results and the manuscript were not changed, and the registered results remain those of v3-real-r1 and of the version corrected in U42. Content: the first author calculated three new test cases by hand, and the record of these calculations was committed first (tag u68b-author-r1); R/U68b_run_A.R (copied from R/U68_run_A.R with only the paths changed, skipping VitalDB) | The first author's wish to check the core algorithms by hand (R26 addendum 01, section 11: test cases calculated by the first author, with new synthetic cases); analysis plan U68b | No (after all registered and post hoc results were known; method check using synthetic data only, not involving real outcomes) |

| Date | Content | Reason | Before results were seen? |
|---|---|---|---|
| | then ran the frozen code twice in independent processes, and the program results were committed (tag u68b-program-r1) before the sealed expected values (U68b_expected_sealed.zip, MD5 5e08cc826e82e7f6f7272c4e8c3c58a1) were opened; program values were compared with the expected values using the tolerances of the exposure part of U68, and the first author's calculations, program outputs, and expected values were compared. The code and the expected values were not changed, and nothing was rerun to make results agree. | | |
| 2026-12-08 | [F19: post hoc computations before submission (post hoc; plan protocol/F19_plan.md, tag f19-plan-r1, committed before the code was written and before any run)] Part A used exposure data and covariates only, read no outcome and set no passphrase: patient-level bootstrap 95% CIs for the 12 Cohen's kappa values of Table 2 (the same 2,000 resamples were regenerated with the frozen code and the original random-number settings that produced the net-difference interval of the same row; the CIs were computed only after the net-difference limits of all 12 rows had been reproduced exactly to stored precision; kappa was undefined in 0 resamples); six 95% CIs for the difference between the two orders of combining sources (frozen reclass, set.seed(20261207) before each comparison; the six point estimates matched the plan); counts for the malignancy and non-elective rows of Table 1 (existing derived variables only; non-elective status cannot be derived for the discovery cohort, and VitalDB has no malignancy variable); two independent runs byte-identical, tag f19-a-r1. Part B read real outcomes and was started by the first author in Git Bash through R/F19_run_real.sh (passphrase read with read -s and not written to any file); outcomes were read only through the frozen gate u28_mode(): Wald 95% CIs for or15, or30 and or60 of registered secondary analysis 2 (restricted cubic splines for O1, O2 and O4, knots at 1, 15 and 73.9 minutes), and one test of nonlinearity per model (B0 confirmed | Pre-submission review recommendations D2 and D3 (discussion package of the external review of 2026-12-07; on 2026-12-07 at 21:53 the first author decided to adopt them and to run one more post hoc computation; the same instruction also covered D4 and P11: Table 1 counts and checks of Table 3 and of reference numbers); analysis plan F19 | No (proposed after all registered and post hoc results were known; plan frozen before the code was written and run; this row was written after the part B results had been computed, as section 5 item 4 of the instruction requires) |

| Date | Content | Reason | Before results were seen? |
| --- | --- | --- | --- |
| | from the code that the frozen p_overall is a 2-df Wald test and that Firth regression was not used, so, as plan item B3 specifies, the 1-df Wald test of the nonlinear spline term was used); code and synthetic test cases were committed before the real run (tag f19-code-r1); in both runs (2026-12-08 11:00–11:28 and 11:28–11:49) the reproduction guard passed and the outputs were identical apart from the run label in the first line, tag f19-real-r1. The plan was not changed after f19-plan-r1. Implementation details: z for the intervals is qnorm(0.975) (the plan gives 1.959964; the difference is below 1e-7; confirmed on 2026-12-08); the corrected per-case classifications for K4 were recomputed from exposure data with the frozen functions of u42-d3fix-code-r1 and were identical, case by case, to the per-case classifications stored by v3-real-r1 in all three cohorts (the files in the clean clone were not read; confirmed on 2026-12-08 that no comparison with them was needed); the A5 scan used supplement_v18pre7.md (permitted by the instruction). Run record: at 10:57 on 2026-12-08 the first author mistyped the passphrase at the first start; the three attempts of run1 (return code 1 each) were all stopped by the frozen gate before any data were read (the two logs that can still be checked contain the gate's message that real mode requires the passphrase to be set after the OSF v3.0 registration; the log of the first attempt was overwritten by the later successful run); no data were read and no result was written; under the script's rules these three attempts were recorded in derived_local/F19/rand_errors.txt, but they are not random R errors; the first author then restarted the script, and each of the two runs succeeded at its first attempt, without retries. Regardless of their size, the results were written, as plan item B5 specifies, into Supplement S10.3, labelled post hoc; the main text does not report the numbers of part B | | |

### A3. Discovery cohort: text of the earlier report (draft v4 S4.1 and S4.2)

[Note added later: in these earlier registered analyses, as in the present study, VitalDB clinical data came from PhysioNet (version 1.0.0) and blood-pressure tracks from the VitalDB Web API (Section S2.7); historical text in Supplementary File 2 that names PhysioNet alone as the source of the tracks is retained verbatim.]

The Methods (from Study population to Missing data and software) and Results of draft v3a, reproduced unchanged; its Tables 2–4 and Figures 2–5 are now Tables S4.2a–S4.2c and Figures S4.8a–S4.8d. Draft v3a's Table 1 and Figure 1 are superseded by Table 1 and Fig. 1 of draft v4, which include the discovery cohort. *Historical record, written on 21 October 2026 (draft v3a, tag ms-draft-v3a); retained verbatim.*

#### S4.1 Methods (draft v3a)

##### *Study population*

We identified major gastrointestinal resections (colorectal, gastric, pancreatic, oesophageal, and hepatobiliary) by procedure name, excluding bariatric procedures and stoma closures. Patients were required to have a diagnosis of gastrointestinal malignancy (ICD-9 150-157 or 159, ICD-10 C15-C26, or a matching diagnosis name, excluding secondary, in situ, and history-of codes) recorded at the index visit or elsewhere in the patient's record. Because the past-history table is undated, a diagnosis found only there may refer to a previously treated tumour; a pre-specified sensitivity analysis was therefore restricted to surgeries with a cancer diagnosis at the index visit. All 35 procedure names that met the matching rules were reviewed individually and were resections of the target organs. We excluded patients younger than 18 years, surgeries with inadequate intraoperative blood-pressure data (fewer than 10 readings or coverage of less than 50% of the case duration), and patients with a diagnosis of dialysis dependence or end-stage renal disease. When a patient had more than one eligible surgery, only the earliest was included. Codes, procedure names, and matching rules are listed in Supplement S12.

##### *Exposure*

The primary exposure was the cumulative number of minutes with MAP below 65 mmHg between operating-room entry and exit. For each surgery, invasive arterial readings were used when at least 10 arterial flowsheet records were available (a mean-pressure record and a systolic/diastolic record at the same time count as two); otherwise non-invasive cuff readings were used. Directly recorded MAP was preferred; otherwise MAP was calculated as (systolic + 2 × diastolic)/3. Readings below 20 or above 200 mmHg were removed as artefacts, simultaneous readings were summarised by their median, and each reading was carried forward until the next reading for at most 15 minutes, so that gaps in monitoring were not counted as either hypotension or normotension. Area under a MAP of 65 mmHg (AUC65, mmHg·min), time-weighted average below 65 mmHg (TWA65, AUC65 divided by monitored time), and minutes below 55 mmHg were calculated in the same way for sensitivity analyses.

##### *Outcomes*

The primary outcome, prolonged stay, was a composite of prolonged postoperative length of stay or in-hospital death. Postoperative length of stay was the time from operating-room exit to hospital discharge. Stay was classified as prolonged when it exceeded the 75th percentile for the procedure type, calculated separately for colorectal, pancreatic, gastric, and oesophageal procedures as the protocol specified; types with fewer than 30 surgeries were to be combined as "other", which in this cohort comprised only the 14 hepatobiliary surgeries. Because the cut-off is a within-procedure percentile, about 25% of patients have the outcome by construction, and the threshold reflects this cohort's distribution rather than a clinical standard. In-hospital death (discharge disposition "expired") counted as the outcome.

The secondary outcome was non-home discharge: dispositions beginning with "Home" (routine, or with home health services) were classified as home and all others as non-home (Supplement S14); patients who died in hospital were excluded from this analysis.

The exploratory outcome was acute kidney injury within 7 days by modified Kidney Disease: Improving Global Outcomes creatinine criteria without the urine-output criterion (at least 0.3 mg/dL above baseline within 48 hours, or at least 1.5 times baseline within 7 days, of operating-room exit; the baseline, the most recent value <4.0 mg/dL within 30 days before operating-room entry, could precede the 48-hour window). It was analysed, unadjusted, only in the small and selected subset with a baseline and at least one postoperative creatinine.

##### *Covariates*

Covariates were chosen a priori. Preoperative factors that may affect both intraoperative blood pressure and recovery were age, sex, American Society of Anesthesiologists (ASA) physical status (1-2, 3, 4-5), procedure type, laparoscopic or robotic versus open approach, and diagnoses of hypertension, diabetes, chronic kidney disease, and anaemia. Case duration (log-transformed) was also included. It is not a preoperative variable: we adjusted for it as a proxy for surgical complexity, which affects both the time at risk of hypotension and recovery, but hypotension and its treatment may themselves prolong surgery, so adjusting for duration may partly over-adjust. The assumed causal structure is shown as a directed acyclic graph (Supplementary Figure S4.8g), drawn with dagitty, which distinguishes preoperative confounders, surgical complexity (with case duration as its proxy), unmeasured illness severity, and intraoperative treatment responses or mediators (blood loss, fluids, vasopressors, and transfusion). Comorbidities were identified from ICD-9 and ICD-10 codes and diagnosis names in the index-visit and past-history tables; absence of a record was treated as absence of the condition. Following a rule fixed before the association was examined, variables with less than 90% coverage in a data-completeness audit (Supplement S13) were not included in the primary model: body mass index (BMI; 76.6% coverage), baseline estimated glomerular filtration rate, and preoperative haemoglobin (17.0% each). Diagnosis-based chronic kidney disease and anaemia were used in place of the last two. Heart failure was initially listed as a covariate but was removed, before the exposure-outcome association was examined, because fewer than 11 patients had the diagnosis (not a pre-set rule; recorded in the deviation log, Supplement S1). Intraoperative fluids, vasopressors, and transfusion were regarded as treatment responses or mediators and were not included in the primary model, because adjusting for them would block part of any effect of hypotension; the pre-specified sensitivity analysis with vasopressor adjustment should be read accordingly.

##### *Statistical analysis*

Baseline characteristics were described by exposure group (0, >0-5, >5-15, >15-30, and >30 minutes) using medians with interquartile ranges (IQRs) or counts with percentages, and differences were summarised with standardised mean differences rather than P values.

The protocol specified the primary analysis as multivariable logistic regression with the exposure modelled as a restricted cubic spline with three knots[21], adjusted for all covariates, and the primary inference as the overall Wald test of the exposure terms. The knots were placed at the default locations of the rms package; because of the many zero values, these were 1, 15, and 74 minutes (the 23rd, 63rd, and 92nd percentiles of the exposure distribution). Non-linearity was assessed with the Wald test of the non-linear term. With 183 events and 16 model degrees of freedom, there were about 11.4 events per degree of freedom. The protocol also specified reporting the OR per 10 minutes "for clinical interpretation" but did not specify the model; the code committed before results were seen estimated it from a separate model with a linear exposure term and the same covariates. We therefore label the linear OR per 10 minutes a secondary estimate, not a pre-specified primary result; its use as the main effect summary was decided after results were seen, so linear and spline estimates are presented side by side (Table S4.2a; Supplement S4.4).

Pre-specified sensitivity analyses were: (1) inverse-probability weighting for exposure of ≥15 versus <15 minutes, with propensity scores estimated by generalised boosted models and balance judged adequate if all standardised mean differences were below 0.1; (2) alternative exposures (minutes below 55 mmHg, AUC65, and TWA65); (3) a relative threshold, minutes with MAP more than 20% below a preoperative baseline (median of PRE-OP readings in the 24 hours before operating-room entry); (4) restriction to surgeries with a cancer diagnosis at the index visit; (5) exclusion of emergent procedures; (6) restriction to arterial-line monitoring; (7) additional adjustment for intraoperative vasopressors; (8) E-values[22]; and (9) multiple imputation of BMI by chained equations (20 imputations) with BMI added to the model. Intraoperative fluid volume, originally planned for analysis (7), could not be calculated because fluid records were mostly infusion rates without volumes; this deviation was recorded before results were seen (an exploratory analysis below used a crude proxy without units). Exploratory subgroup analyses examined interaction with procedure type (colorectal versus other), chronic kidney disease, and surgical approach.

No adjustment was made for multiple comparisons; the sensitivity and subgroup analyses were used to assess robustness and are not independent hypothesis tests. All bootstrap and simulation procedures (generalised boosted models, multiple imputation, the specification-curve null distribution, g-computation, and calibration) used a fixed random seed (20261009).

The secondary outcome was analysed with a reduced model fixed in advance (linear exposure, age, ASA physical status, colorectal versus other procedure, and surgical approach). For acute kidney injury we report only descriptive statistics and an unadjusted OR, because of the small number of events.

#### *Supplementary analyses registered after the primary results*

##### Registration, timing and safeguards

The supplementary analyses were planned after the primary MOVER results reported above were known, in two stages. Each stage was registered on the Open Science Framework before any of its analyses was run with real outcome data: version 1.1 (Modules A–D) on 11 October 2026 (https://osf.io/4dp58), and version 2.0 (Modules E, F, H and I, and two sensitivity models) on 14 October 2026 (https://osf.io/dujma), after all version 1.1 results were known. Each plan lists the information already available when it was written. The primary MOVER analysis was not pre-registered, and its status as described above is unchanged.

Until registration, all association code was run only on data in which the outcome had been randomly permuted across patients, with numerical output masked, and a software guard blocked access to real outcomes. The analysis code was frozen with a version-control tag before each stage was run (Supplement S3). Every real-outcome analysis in version 2.0 was run twice, in two independent R processes, and results were accepted only if the two runs were identical. In version 1.1, the only change after registration added automatic retries for a transient software error, before any real-outcome result was produced; the changes after registration of version 2.0 are described in Supplement S5.1. All deviations, with their timing relative to the results, are listed in Supplement S1.

#### Module A: within-patient measurement-processing experiment

To examine whether the way blood pressure is recorded or released affects the estimated association, we compared exposure versions derived from the same patients' arterial recordings. The populations were the MOVER surgeries monitored by arterial line (n = 320) and the VitalDB primary-cohort surgeries with an arterial source that met the same quality rule (n = 745; 738 with complete covariates). The reference series was the arterial MAP as recorded each minute in MOVER, and the native arterial signal (about every 2 seconds) in VitalDB. Four processed versions were built from the per-minute series: one value every 3 minutes (D1) or every 5 minutes (D2), each carried forward to the next sampling time; the median of each 5-minute window, valid when at least 80% of the window was observed (D3); and D3 followed by replacement of each value with the nearest of 21 cohort-specific percentile values (D4), which mimics the processing applied in some public de-identified releases. Because hypotension clusters at the start of arterial monitoring, each processed version was built at several starting offsets (phases; 0–2 for D1 and 0–4 for the others), and results were averaged over phases.

For each version we described the measurement error in cumulative minutes with MAP below 65 mmHg relative to the reference. The association was estimated with the same logistic model in every version (linear exposure per 10 minutes, adjusted for age, ASA class, procedure group, surgical approach and log case duration). The primary estimand in each cohort was the ratio of the OR per 10 minutes under D3 to that under the reference, averaged over phases on the log scale, with a 95% CI from a paired patient bootstrap (2,000 resamples, refitting all versions and phases in each resample). Pre-specified interpretation rules were: a CI excluding 1 indicates that processing changed the estimate; a CI including 1 and lying within 0.95–1.05 indicates a negligible change;

otherwise the result is inconclusive. Secondary estimands were the corresponding ratios for D1, D2 and D4 (and, in VitalDB, for the per-minute version against the native signal), the OR for $\geq 15$ versus $< 15$ minutes under each version, and the average risk difference per additional 10 minutes by g-computation (Supplement S5.1).

#### Module B: replication in VitalDB

VitalDB is a public database of 6,388 non-cardiac surgical cases at Seoul National University Hospital, 2016–2017, with high-resolution intraoperative vital signs (PhysioNet version 1.0.0)[23-25]. Eligible surgeries were identified with a fixed text whitelist and mapped to the five MOVER procedure groups; patients with more than one eligible surgery were excluded. The primary population comprised colorectal, gastric and pancreatic resections (n = 1,363; 1,326 with complete covariates), and the secondary population all five groups (n = 1,619; 1,572). Exposure was derived with the same code and rules as in MOVER, over the anaesthesia window. Postoperative stay was measured from the end of surgery to discharge, and prolonged stay was defined as in MOVER, using VitalDB's own procedure-specific 75th percentiles, with in-hospital death counted as an event.

The primary analysis used a restricted cubic spline with knots fixed at the MOVER locations (1.00, 15.00 and 73.90 minutes), adjusted for age, sex, ASA class, procedure group, approach, log case duration, hypertension, diabetes, chronic kidney disease (eGFR $< 60$ mL/min/1.73 $m^2$) and anaemia; the overall Wald test of the exposure terms was the primary inference. For the comparison with MOVER, both cohorts were fitted with a common minimal model (the same covariates without chronic kidney disease and anaemia, which could not be defined comparably), with MOVER restricted to the anaesthesia window, and we computed the ratio of the linear ORs per 10 minutes (VitalDB / MOVER). Replication was classified with pre-specified rules: consistent (same direction, VitalDB CI excluding 1); inconclusive (same direction, CI including 1 with an upper limit at or above the MOVER estimate); not replicated at the MOVER magnitude (CI including 1 with an upper limit below the MOVER estimate); or discordant (opposite direction, CI excluding 1). The two databases were not pooled. Sensitivity analyses, a specification curve restricted to the 384 MOVER specifications that could be reproduced in VitalDB, and Modules C (exploratory outcomes) and D (E-value benchmarking) are described in Supplement S5.2.

#### Module E: the measurement-processing comparison on clinically used scales

Because the ORs per 10 minutes were small, the version 1.1 margin of 0.95–1.05 on the per-10-minute scale could be exceeded only by a large attenuation of the log OR (more than about 67% in MOVER and 88% in VitalDB). Version 2.0 therefore repeated the Module A comparison on scales used clinically, in the same populations, versions and phases, as a secondary and descriptive module; the simulation study (Module F) was its primary module. Exposure was modelled as a restricted cubic spline with the MOVER knots in every version. The primary estimand (E1) was the ratio, processed version over reference, of the spline-based ORs for 60 versus 15 minutes, with D3 as the primary version; 30 versus 15 minutes and the other versions were secondary. The reference point of 15 minutes was chosen before registration by a rule that minimised the expected CI width in simulations; 0 minutes could not be used because fewer than 20 VitalDB arterial-line patients had no exposure, and contrasts were reported only if at least 20 patients in each cohort reached the comparison point. CIs came from a paired bootstrap of 2,000 resamples (seed 20261009).

Each E1 ratio was classified on two questions, whether its CI excluded 1 and whether its CI lay entirely within the margin (0.95–1.05, primary; 0.90–1.11, sensitivity), giving four categories from "no difference detected; practically equivalent" to "inconclusive". The plan recorded in advance that D3 and D4 were expected to be inconclusive in both cohorts because their expected CI widths exceeded the margin. Secondary quantities were the standardised risk difference between 30 or 60 and 15 minutes under each version and its version-minus-reference difference (E2; margin ±1 percentage point, the E1 margin expressed on the risk scale), the maximum difference between version and reference log-OR curves from 0 to 60 minutes (E3; descriptive), the attenuation of the log OR per 10 minutes, $\kappa = \theta\_version / \theta\_reference$ (E5; a re-expression of the version 1.1 results, reported only where the 95% CI of the reference OR excluded 1), and a sensitivity analysis with knots at each version's own quantiles.

#### Module H: which summary of intraoperative hypotension fits best

To ask which component of hypotension is most strongly related to recovery, Module H compared eight exposure metrics computed from the reference blood-pressure series: cumulative minutes with MAP below 65 mmHg (H1); minutes beyond the first 15 (H2); log(1 + minutes) (H3); area under 65 mmHg (H4); minutes below 55 mmHg (H5); minutes within episodes shorter than 3 minutes (H6); minutes within episodes of at least 10 minutes (H7); and minutes below 65 mmHg in the first 30 minutes of arterial monitoring (H8). The primary populations were the two Module A populations, because H6–H8 require continuous arterial data; H1–H5 were also compared in the main MOVER cohort ($n = 730$) and the VitalDB primary cohort. Each metric was entered alone, as a linear term per IQR, in the cohort's model. We report the OR per IQR, the difference in Akaike information criterion from the H1 model ($\Delta$AIC), the C statistic, the proportion of 2,000 bootstrap resamples in which each metric had the lowest AIC, and likelihood-ratio tests of adding each metric to H1 and H1 to each metric. Pre-specified rules were: metrics within 2 AIC units of the best are indistinguishable; a metric is preferred in a cohort only if its AIC is at least 4 lower than that of H1 and it has the lowest AIC in at least 70% of resamples; a preference is replicated only if it holds in both primary cohorts. The plan recorded that, with the available numbers of events, an indistinguishable result was likely and would not show that the metrics are equally harmful.

#### Module I: association within tumour types

The association was estimated within tumour types by adding an exposure (linear, per 10 minutes) × tumour-type interaction to each cohort's full model: colorectal, pancreatic, gastric and oesophageal resections in MOVER (hepatobiliary resections, $n = 14$, kept a main effect without an interaction term), and colorectal, gastric and pancreatic resections in VitalDB. The likelihood-ratio test of the interaction had 3 degrees of freedom in MOVER and 2 in VitalDB. Group-specific estimates were reported only for groups with at least 11 events and 11 non-events. Heterogeneity was to be claimed only if the interaction test gave $P < 0.05$ in a cohort and, among tumour types present and reportable in both cohorts, the groups with the largest and smallest ORs in that cohort were in the same order in the other cohort; otherwise the result was "no consistent heterogeneity". Oesophageal resections were present only in MOVER and were reported descriptively.

#### Sensitivity models without case duration or without ASA class

Case duration may lie partly on the pathway from hypotension to prolonged stay, and ASA class is associated with comorbidities. Version 2.0 therefore pre-specified, regardless of collinearity diagnostics, two sensitivity models in both cohorts: the full model (a) without log case duration and (b) without ASA class, each with the linear OR per 10 minutes and the overall spline test. Collinearity diagnostics (generalised variance inflation factors) were computed from exposure and covariate data only, before registration; no covariate exceeded the pre-specified threshold ($GVIF^{(1/(2 \cdot df))} > 2.24$; largest value 1.39) (Supplement S5.4).

#### Module F: plasmode simulation study

To learn under which assumptions about the harmful component of hypotension the Module A conclusion holds, we performed a plasmode simulation study[26], planned and reported following the ADEMP structure[27]. Real exposure series and covariates were kept fixed and outcomes were simulated. Base populations were the two Module A populations (P1, n = 320; P2, n = 738), the full arterial-line populations of each database with complete covariates (P3, MOVER, n = 8,279; P4, VitalDB, n = 3,247), and random subsamples of 750 patients drawn afresh from P3 and P4 in each replicate (P3s, P4s). Outcomes were generated from $\text{logit } P(Y = 1) = \alpha + \gamma^T Z + f_m(X)$, where X was the reference blood-pressure series, the covariate effects $\gamma$ were fixed in advance at moderate round values (not estimated from outcome data), $\alpha$ gave a marginal risk of 0.25, and $f_m(X)$ represented one of eight mechanisms: no effect (M0), cumulative minutes below 65 mmHg (M1), minutes beyond 15 (M2), a saturating function (M3), area under 65 mmHg (M4), minutes in episodes shorter than 3 minutes (M5), minutes in episodes of at least 10 minutes (M6), and minutes in the first 30 minutes of arterial monitoring (M7). For each mechanism, the effect size was calibrated so that the full-resolution linear working model gave an OR of 1.10 per 10 minutes (the MOVER estimate), so every mechanism produced the same apparent association; $\beta$ was capped so that the OR of the mechanism's own component was at most 3.0 (per 10 minutes; per 100 mmHg·min for M4; per unit of log(1 + minutes) for M3), and where the cap bound, the achieved OR is reported. M1 and M5 were also run at an OR of 1.25 in all six populations, and M1 and M5 in P1 and P2 with $\gamma = 0$. This gave 64 scenarios with 1,000 replicates each; the registered fallback (500 replicates for P3 and P4 if the projected run time exceeded 48 hours) was not triggered.

The main descriptive quantity was the true attenuation of the log OR per 10 minutes, $\kappa = \theta\_version / \theta\_reference$, which expresses proportional change on the log-OR scale but need not remain constant across effect sizes; bias, coverage and the decision measures referred to the true ratio of ORs, $\rho = \exp(\theta\_version - \theta\_reference)$, obtained from 200 stacked outcome draws per scenario. The target was agreement between processed and full-resolution analyses, not the causal effect of hypotension. Methods evaluated were the Module A procedure (with the version 1.1 rule and the version 2.0 dual-reporting rule), the ≥ 15-minute dichotomised model, the Module E spline contrasts, and a prediction from the regression-calibration factor. Performance measures were bias, empirical and model-based standard errors, coverage, the proportions of replicates in each decision category, false reassurance (a "negligible" verdict when the true ratio lay outside 0.95–1.05, or the true $\kappa$ outside 0.90–1.10), false alarm (a "changed" verdict when the true ratio was within 0.99–1.01), and relative efficiency (RE_lin, the ratio of the expected Wald $\chi^2$ statistics for the association, processed over reference), each with Monte Carlo standard errors. CIs within replicates used a sandwich variance; this was checked against a 500-resample paired bootstrap in 100 replicates of two scenarios. The simulation was not used to infer which mechanism operates in MOVER or VitalDB, and the real Module A results were not compared with scenarios to select a mechanism.

##### *Specification curve analysis*

We varied six analytic choices: hypotension threshold (MAP below 55, 60, 65, or 70 mmHg, or a fall of ≥20% or ≥30% below the preoperative baseline); exposure metric (cumulative minutes, AUC, TWA, or any episode of ≥5 minutes); blood-pressure source (all surgeries, arterial only, or cuff only); artefact range (20-200 or 40-160 mmHg); maximum carry-forward of a reading (5 or 15 minutes); and model (covariate-adjusted logistic regression or inverse-probability weighting with logistic propensity scores, for which continuous exposures were dichotomised at their 67th percentile). This gave 576 specifications, all using the same outcome and covariates. Following the framework of Simonsohn and colleagues[18], we report the median effect, the number of specifications with a statistically significant effect in the dominant direction, and the combined (Stouffer) Z statistic. In this pre-specified summary, continuous exposures were expressed per SD and binary exposures as exposed versus unexposed. Their null distributions were generated by a parametric bootstrap: because the original procedure, which removes the estimated effect from the outcome, applies to linear models, for our binary outcome we simulated outcomes from a covariate-only logistic model, so that covariate-outcome relations were preserved and the exposure-outcome association was null. In each replicate one simulated outcome vector was used for all specifications, preserving their correlation, and each specification used the same patients, exposure, and estimator as in the observed analysis. The original analysis used 500 replicates; during pre-submission review we increased this to 2,000 (post hoc; same seed) and report the Monte Carlo standard error of each P value, $\mathrm{sqrt}(P(1 - P)/2{,}000)$. Empirical P values were $(k + 1)/(N + 1)$. This reference distribution assumes that the covariate-only model is correctly specified and is valid for statistics that summarise all specifications together, not for any single specification. Weighted specifications whose largest standardised mean difference after weighting was 0.1 or more were flagged as having failed balance, and summaries are also reported without them (post hoc). As a post hoc extension reported separately from the 576 original specifications, the 216 continuous-exposure logistic specifications were refitted with a restricted cubic spline for the exposure. Details of every specification are given in Supplement S4.7. Presenting results separately for the 216 specifications with a continuous exposure (ORs per IQR) and the 360 with a binary exposure (any episode of ≥5 minutes, or inverse-probability weighting) was decided after results were seen; the pre-specified summary of all 576 is also reported.

##### *Post hoc analyses*

The following analyses were decided after the main results were seen and are reported in full regardless of direction (Supplement S1 lists the decision dates and reasons). For the binary exposure we used entropy balancing[28]. We calculated E-values for clinically interpretable contrasts and standardised absolute risks by g-computation[29] from both the linear and spline models (exposure set to 0, 15, 30, or 60 minutes for everyone, covariates as observed, predicted risks averaged; the average risk difference per 10 minutes was the mean change in predicted risk when each patient's exposure was increased by 10 minutes), with bootstrap percentile CIs from 1,000 resamples (knots fixed). Because hypotension cannot be directly assigned, these contrasts translate the ORs to an absolute scale and are not estimates of an intervention effect. We treated postoperative length of stay as a time-to-event outcome, with discharge alive as the event and in-hospital death as a competing event, analysed with cause-specific Cox and Fine-Gray models[30]. Additional adjustments were for neuraxial anaesthesia or epidural catheter, the preoperative baseline MAP, and blood-pressure source. Estimates were also made within tertiles of case duration, excluding influential observations, and after winsorising the exposure at the 99th percentile. We assessed calibration of the primary model and compared analysed surgeries with those excluded for inadequate blood-pressure data. Two further analyses had pre-set coverage thresholds: adjustment for intraoperative blood loss and transfusion (required ≥80% coverage), and an exploratory reanalysis of the relative threshold using only PRE-OP readings taken at least 2 hours before operating-room entry as the baseline (required ≥50% coverage; proposed after the relative-threshold result was seen and intended only to generate hypotheses). During pre-submission review we added further post hoc analyses, each with its definition recorded before it was run. Of the outcome definition: excluding the hepatobiliary group; using the 90th instead of the 75th percentile; and linear regression of log postoperative length of stay (in-hospital deaths excluded). For the cause-specific Cox model we report the Schoenfeld test for the exposure and globally, and, because proportional hazards did not hold for the exposure, a model with an exposure × log(time) interaction and a piecewise model (days 0-5, 5-10, and after 10). Of adjustment: adding log intraoperative blood loss in surgeries with a record (as the largest single record and as the sum of records, because whether records were cumulative or incremental was uncertain); excluding surgeries that began more than 24 hours after admission (a crude proxy for non-elective surgery); a four-knot spline for log duration, a procedure type by log duration interaction, and estimates stratified by procedure type (colorectal, pancreatic, other). Of the exposure construction: choosing the monitor at each time point (arterial when available, otherwise cuff); restricting to surgeries with at least 95% monitoring coverage; carrying each reading forward for at most 10 or 5 minutes, or counting it for only 1 minute (a lower bound); and using anaesthesia start to end as the time window. We also compared arterial and cuff readings taken within 2 minutes of each other in the same surgery (Bland-Altman analysis). A negative-control exposure added after the main results were seen proved structurally invalid and is not used as evidence; it is described, with the reason, only in Supplement S4.5[31].

##### *Post hoc and exploratory analyses after the registered plans*

After all pre-specified and registered results were known, four further sets of analyses were decided in October 2026, prompted by questions from a clinical co-author and by the aim of making the results clinically interpretable. Each set was written as a plan and committed under a version-control tag before its analysis code was written (scripts run beforehand to check data availability counted outcome events overall but did not relate them to any exposure), rehearsed twice on data with permuted outcomes, frozen, and then run twice on real outcomes in independent processes with identical results; none was registered, no adjustment was made for multiplicity, and all results are reported (Supplement S6.1–S6.5 and S11.1). Sets 1, 2 and 4 are labelled post hoc; set 3 was designed explicitly to generate hypotheses and is labelled exploratory.

*Set 1: vasopressors and robustness.* In MOVER, we described intraoperative vasopressor use (none, boluses only, or any infusion; infusions were identified from dose units per minute or per hour or from the drug name) and added an exposure × infusion interaction to the linear model. In VitalDB, we excluded patients who received intraoperative transfusion, estimated the association within tertiles of case duration, modelled TWA65, and modelled log postoperative stay among survivors by linear regression. The MOVER estimate for log postoperative stay (above) was re-expressed per 60 minutes.

*Set 2: clinical translation and harder outcomes.* From the spline models, we estimated the predicted probability of prolonged stay at 0, 15, 30 and 60 minutes for two reference patients: A, a 55-year-old man, ASA 1–2, without comorbidity, undergoing laparoscopic colorectal resection of median duration; and B, a 75-year-old man, ASA 3, with hypertension and diabetes, undergoing open pancreatic resection of 75th-percentile duration. Potential impact fractions were estimated by g-computation for four scenarios (no hypotension; each patient's exposure capped at 15 or at 30 minutes; each episode truncated at 5 minutes), with 2,000 bootstrap resamples; they describe what the association would imply if it were causal and are not estimates of the effect of an intervention. From the piecewise cause-specific Cox model described above, we estimated model-based net probabilities of discharge by postoperative days 4 and 5 for the reference patients, with deaths censored; these are not cumulative incidences accounting for competing death. Using exposure data only, we compared the proportion of arterial-line surgeries exceeding three threshold indicators (MAP below 65 mmHg for 15 minutes or more, and below 55 mmHg for 20 and for 10 minutes or more, approximating quality measures that count more than 15, 20 and 10 minutes; Supplement S6.2) between full-resolution data and five-minute medians, and we described hypotension episodes and the distribution of the burden across patient groups. Three harder outcomes were analysed in MOVER with the full model: reoperation, defined as any further surgery record for the same patient after operating-room exit and before discharge, planned or unplanned and therefore not necessarily a complication (in a sensitivity definition, records of minor procedures such as tracheostomy, gastrostomy, line or port placement, endoscopy and dressing changes were not counted); non-home discharge among survivors, refitted with the full model (the plan counted discharge to hospice at home as home, unlike the pre-specified secondary outcome, which differs for fewer than 11 patients; sets 3 and 4 used the pre-specified classification); and a composite of in-hospital death, reoperation, stage 2 or higher acute kidney injury and non-home discharge; acute kidney injury could be assessed only in the 120 patients (16%) with creatinine measurements, the others were assigned no acute-kidney-injury component in the original calculation, which does not establish that kidney injury was absent; the composite therefore mainly reflects its other components and cannot be interpreted as fully ascertained postoperative morbidity. Acute kidney injury was to be modelled only if there were at least 30 events. These outcomes had 51 to 128 events, so full-model estimates rest on few events per parameter; for non-home discharge, the pre-specified reduced model is the primary estimate.

*Set 3: exploratory analyses.* To ask whether the association came from hypotension that was not treated or from hypotension that persisted despite treatment, cumulative minutes were divided into minutes in episodes in which no vasopressor was given, minutes before the first vasopressor dose in treated episodes, and minutes after it; a dose recorded up to 2 minutes before an episode began or up to 5 minutes after it ended counted as treatment of that episode. Minutes in the first 30 minutes after the start of anaesthesia (the induction period) were modelled separately from the remaining minutes. We also examined the speed of treatment (the median time to first treatment, and the proportion of episodes of at least 3 minutes treated within 5 minutes), postoperative hypotension (any MAP below 65 mmHg or systolic pressure below 90 mmHg 2–24 hours after operating-room exit; the patient's location was not verified), blood loss (records within the operating-room times, available for 493 surgeries, whereas the 579 above also counted records up to 1 hour after leaving the operating room), a crude fluid measure (the sum of flowsheet entries labelled as volume, whose units are not recorded, per case hour; 690 surgeries), urine output per case hour and vasopressor doses (each added to the model separately), effect modification by ASA class, age, approach and arterial monitoring, spline contrasts for the harder outcomes, a three-segment piecewise-linear model (minutes 0–15, 15–30 and beyond 30; alternative breakpoints 10/30, 15/45 and 20/40), absolute risks and potential impact for the harder outcomes, and return to the operating room restricted to operative procedures (excluding interventional radiology, endoscopic, drain-insertion and other non-operative procedures), analysed with Firth's penalised logistic regression[32] because it had fewer than 30 events. Before the analyses, we recorded how the main patterns would be read: a larger association for minutes before treatment would point to delayed treatment; a larger association for minutes after treatment, to refractory hypotension as a marker of severity; similar associations, to no additional information; and a steeper slope beyond 30 minutes for the primary outcome, non-home discharge and the composite, to risk concentrated in prolonged hypotension.

*Set 4: continuous minutes versus a threshold.* We compared models in which the exposure entered as continuous minutes (linear), as an indicator of 15 minutes or more (matching the 2026 ePreop31 definition and approximating MPOG BP-03, which counts more than 15 minutes; 13 patients had exactly 15 minutes), as an indicator of 30 minutes or more, and as continuous minutes plus the 15-minute indicator, by Akaike information criterion (AIC; differences of at least 2 regarded as distinguishable), for the primary outcome in both databases and for non-home discharge and the composite in MOVER.

##### *Missing data and software*

No covariate in the primary model had missing values, but only because comorbidities were coded as absent when no diagnosis was recorded; this coding treats "no record" as "no disease" and may misclassify patients (Supplement S14 lists the source, identification rule, handling of unknown values, and likely direction of misclassification for each covariate). BMI (23.4% missing) was not in the primary model; for the pre-specified sensitivity analysis it was imputed by predictive mean matching (mice defaults, 5 iterations, 20 imputations, fixed seed), with the outcome, the exposure, and all primary-model covariates in the imputation model. Imputed and observed BMI had similar distributions (median 25.9 in both; Supplement S14). Neither the complete-case analysis nor multiple imputation can rule out missingness that depends on unrecorded factors. Analyses used R 4.6.1 with the packages data.table, arrow, rms, WeightIt, cobalt, mice, EValue, survival, cmprsk, and logistf; package versions are recorded in an renv lockfile, except logistf (version 1.26.1), which was added for one exploratory analysis and is recorded in the analysis log. All code will be made publicly available on publication (see Data availability). Counts below 11 were suppressed in internal analysis outputs as a project safeguard; tables in this manuscript report exact counts.

---

#### S4.2 Results (draft v3a)

##### *Study population*

Of 64,354 surgical records in the Epic portion of MOVER (39,683 patients), 1,499 (1,420 patients) were major gastrointestinal resections by procedure name, and 823 of these, in

780 patients, had a gastrointestinal cancer diagnosis (Figure 1). Of these, 65 surgeries (45 patients) were excluded for inadequate intraoperative blood-pressure data, 5 (5 patients) for a dialysis or end-stage renal disease diagnosis, and 23 because they were later surgeries in patients already included, leaving 730 surgeries in 730 patients (Figure 1). No patient was younger than 18 years. Surgeries excluded for inadequate blood-pressure data (compared at the surgery level) were similar to analysed surgeries in age, sex, procedure type, approach, and case duration (all standardised mean differences ≤0.20), except that ASA physical status 4-5 was more common among excluded surgeries (8.0% vs 2.3%; standardised mean difference 0.26; Supplementary Table S4.3a).

The median age was 64 years (IQR 55-73), and 321 patients (44.0%) were female (Table 1). Colorectal resections accounted for 429 surgeries (58.8%), pancreatic for 184 (25.2%), gastric for 53 (7.3%), oesophageal for 50 (6.8%), and hepatobiliary for 14 (1.9%); 524 (71.8%) were laparoscopic or robotic. The median case duration was 342 minutes (IQR 247-495). Emergency procedures could not be identified (see below); 73 surgeries (10.0%) began more than 24 hours after hospital admission.

MAP fell below 65 mmHg at least once in 581 surgeries (79.6%). The median cumulative time below 65 mmHg was 9 minutes (IQR 2-27; 90th percentile 63). Surgeries with longer exposure were longer, more often pancreatic, more often open, and more often monitored with an arterial line (Table 1).

##### *Outcomes*

Prolonged stay occurred in 183 of 730 patients (25.1%). Fewer than 11 of these events were in-hospital deaths, so the composite outcome was almost entirely prolonged postoperative stay. The median postoperative length of stay was 4.1 days (IQR 2.7-7.7); the 75th-percentile cut-offs were 5.0 days for colorectal, 9.6 for pancreatic, 5.1 for gastric, and 11.0 for oesophageal procedures, and 5.6 days for the hepatobiliary group. Unadjusted outcome rates were 15.4% (23/149) with no exposure, 23.0%, 25.1%, and 21.2% in the >0-5, >5-15, and >15-30 minute groups, and 37.7% (63/167) with more than 30 minutes. Non-home discharge occurred in 64 survivors (8.8%).

*Primary analysis*

In the pre-specified primary analysis, the spline model, cumulative minutes with MAP below 65 mmHg were associated with prolonged stay (overall test, $P = 0.004$; Figure S4.8a). The test of non-linearity provided no evidence of departure from linearity ($P = 0.556$), but this test has limited power, so it does not show that the association is linear. In the secondary linear model, each additional 10 minutes was associated with an OR of 1.10 (95% CI 1.04-1.17; $P < 0.001$). The reported spline contrasts (10, IQR, and 60 versus 0 minutes; Table S4.2a) were in the same direction, but their confidence intervals included 1; the pointwise interval of the dose-response curve excluded 1 only above about 78 minutes (around the 94th percentile of exposure), where data are sparse (Figure S4.8a). For example, for 60 versus 0 minutes the OR was 1.53 (0.83-2.83) in the spline model and 1.79 (1.27-2.51) in the linear model, and the standardised risk difference was 6.8 percentage points (-2.6 to 16.2) and 9.2 percentage points (3.8 to 15.5), respectively. The E-value for the linear per-10-minute OR was 1.28 (confidence-limit E-value 1.16). After bootstrap correction for optimism (200 replicates), the mean absolute calibration error of the spline model was 0.015 (Supplementary Figure S4.8e), the C statistic was 0.745 (apparent 0.772), and the calibration slope was 0.85, indicating some overfitting (Hosmer-Lemeshow $P = 0.55$); the model was used to estimate an association, not to predict individual risk.

**Table S4.2a. Effect estimates from the pre-specified spline model and the secondary linear model**

| Quantity | Spline model (pre-specified primary model) | Linear model (secondary) |
| --- | --- | --- |
| OR per 10 minutes [a] | 1.03 (0.82-1.29) | 1.10 (1.04-1.17) |
| OR, IQR contrast (27 vs 2 minutes) [b] | 1.12 (0.72-1.74) | 1.27 (1.10-1.46) |
| OR, 60 vs 0 minutes [b] | 1.53 (0.83-2.83) | 1.79 (1.27-2.51) |
| Standardised risk, all 0 minutes [b] | 22.3% (17.8-27.3) | 21.3% (17.8-25.0) |
| Standardised risk, all 15 minutes | 23.0% (19.7-26.5) | 23.4% (20.4-26.7) |
| Standardised risk, all 30 minutes | 24.4% (19.7-29.7) | 25.7% (22.5-29.0) |
| Standardised risk, all 60 minutes | 29.0% (22.9-36.2) | 30.5% (25.9-36.3) |
| Risk difference, 15 vs 0 minutes (percentage points) | 0.8 (-4.0 to 5.4) | 2.1 (0.9 to 3.4) |
| Risk difference, 30 vs 0 minutes | 2.1 (-5.5 to 10.1) | 4.4 (1.9 to 7.1) |
| Risk difference, 60 vs 0 minutes | 6.8 (-2.6 to 16.2) | 9.2 (3.8 to 15.5) |
| Average risk difference per additional 10 | 0.9 (-1.1 to 3.0) | 1.5 (0.6 to 2.4) |

| Quantity | Spline model (pre-specified primary model) | Linear model (secondary) |
| --- | --- | --- |
| minutes | | |
| E-value, per 10 minutes [a, c] | 1.14 / 1.00 | 1.28 / 1.16 |
| E-value, IQR contrast [b] | 1.31 / 1.00 | 1.51 / 1.28 |
| E-value, 60 vs 0 minutes [b] | 1.78 / 1.00 | 2.01 / 1.51 |

Values are estimates with 95% CIs. Standardised risks and risk differences are from g-computation with 1,000 bootstrap replicates. E-values are shown as point estimate / confidence limit (1.00 indicates that the confidence interval includes the null) and were calculated for a common outcome. Pre-specified primary analysis: the spline model, with the overall test of the spline terms ($P = 0.004$) as the primary inference and the dose-response curve (Figure S4.8a). Linear model: secondary estimate; the protocol specified an OR per 10 minutes but its text did not specify the model (see Methods). [a] In the spline model, the OR per 10 minutes depends on the starting point; the contrast shown is 10 versus 0 minutes. [b] Post hoc: the IQR and 60-versus-0 contrasts, all g-computation quantities (standardised risks and risk differences, this row and the rows below it), and these E-values were added after the main results were seen (Supplement S1). [c] The E-value for the linear per-10-minute OR was planned (protocol robustness analysis 8); the spline 10-versus-0 E-value is post hoc.

##### *Pre-specified sensitivity and secondary analyses*

Results are shown in Figure S4.8b and Supplement S4.6. Associations were consistent for minutes below 55 mmHg (OR per IQR of 4 minutes 1.17, 1.06-1.29), AUC65 (per IQR of 156 mmHg·min, 1.24, 1.09-1.40), and TWA65 (per IQR of 0.41 mmHg, 1.25, 1.10-1.43); in surgeries with a cancer diagnosis at the index visit ($n = 597$; OR per 10 minutes 1.11, 1.04-1.18); with arterial-line monitoring only ($n = 320$; 1.09, 1.03-1.16); with additional adjustment for intraoperative vasopressors, given in 593 surgeries (81.2%) (1.10, 1.04-1.16); and with BMI multiply imputed (1.10, 1.04-1.17). The pre-specified exclusion of emergent procedures was uninformative: no procedure name in the cohort contained "emergent", but MOVER has no emergency flag and its ASA field has no "E" modifier, so emergency surgery could not be identified rather than being absent (Supplement S4.6).

Minutes with MAP more than 20% below the preoperative baseline were not associated with the outcome (n = 702; OR per 10 minutes 1.00, 0.98-1.01; $P = 0.77$). For the dichotomised exposure (≥15 vs <15 minutes), inverse-probability weighting with generalised boosted models did not achieve adequate balance (largest standardised mean difference after weighting 0.190, for case duration), so its estimate (OR 1.27, 0.87-1.83) is not interpretable.

The association was similar for non-home discharge (OR per 10 minutes 1.11, 1.05-1.18). In exploratory subgroup analyses, there was no evidence that the association differed by procedure type, chronic kidney disease, or surgical approach (interaction $P = 0.84$, 0.58, and 0.21); these tests had limited power (for example, only 17 patients had chronic kidney disease), so they do not show that the association is the same across subgroups. In the acute kidney injury subset (120 surgeries, 17 events), the unadjusted OR per 10 minutes was 1.12 (1.01-1.25).

##### *Specification curve analysis*

In the pre-specified summary across all 576 specifications (continuous exposures per SD, binary exposures exposed versus unexposed), the median OR was 1.19 and was not distinguishable from the null distribution ($P = 0.077$; $P = 0.084$ with the 500 replicates originally planned); 116 specifications (20%) were statistically significant in the direction of the median ($P = 0.020$) and the combined Z was 25.2 ($P = 0.034$); all three P values are from the same 2,000 replicates (Figure S4.8c). Because continuous and binary specifications estimate effects on different scales, a single median across all 576 has no clear interpretation (the count of significant specifications and the combined Z do not depend on scale); the following grouped results, with continuous exposures per IQR, are post hoc. Among the 216 specifications with a continuous exposure, the median OR per IQR was 1.12 (null-distribution $P = 0.028$; Monte Carlo standard error 0.004); 94 specifications (44%) showed a statistically significant positive association ($P = 0.004$), and the combined Z statistic was 25.8 ($P = 0.003$) (Supplementary Figure S4.8f). Specifications using absolute thresholds mostly showed positive associations, whereas none using relative thresholds was statistically significant. Among the 360 specifications with a binary exposure, the median OR was 1.17 ($P = 0.227$), 22 specifications (6%) were significant ($P = 0.197$), and the combined Z was 11.9 ($P = 0.191$) (Figure S4.8cB; Supplementary Figure S4.8f). Balance failed in 77 of the 288 inverse-probability-weighted specifications (largest standardised mean difference after weighting 0.1 or more; most often with arterial-line monitoring only); excluding them (post hoc), 18 of the remaining 283 binary specifications (6%) were significant ($P = 0.180$). Except where stated, these P values are from 2,000 null replicates (Monte Carlo standard errors 0.001-0.011; Supplement S4.7). In the post hoc extension, refitting the 216 continuous specifications with a spline gave an overall test P below 0.05 in 88 (41%), all of them with absolute thresholds (none of the 72 relative-threshold specifications); the median OR for the 75th versus 25th percentile of exposure was 1.10 for absolute thresholds, 0.78 for relative thresholds, and 1.00 overall.

##### *Post hoc analyses*

Entropy balancing achieved exact balance of covariate means for the dichotomised exposure; the weighted OR was 1.25 (0.89-1.78; $P = 0.20$). With additional adjustment for neuraxial anaesthesia or epidural catheter (at least 80 surgeries, 11.0%, mostly identified from the primary anaesthesia type), the preoperative baseline MAP ($n = 702$), both together, or blood-pressure source, the OR per 10 minutes ranged from 1.09 to 1.10. Excluding 46 influential observations (absolute dfbetas for the exposure above $2/\sqrt{n}$) gave an OR of 1.21 (1.08-1.36); the excluded surgeries had more exposure (median 80 minutes), were longer and more often pancreatic, and had a higher outcome rate (61%), so the larger estimate after their removal does not show robustness. Winsorising the exposure at its 99th percentile (192 minutes) gave 1.11 (1.04-1.17). Across tertiles of case duration, ORs per 10 minutes were 1.59 (1.03-2.47) for 61-274 minutes (28 events), 0.96 (0.81-1.15) for 275-422 minutes (62 events), and 1.12 (1.05-1.19) for 423-1,258 minutes (93 events) (interaction $P = 0.075$); there was no monotonic trend, and the shortest tertile had few events. In time-to-event analyses, each additional 10 minutes was associated with slower discharge alive (cause-specific hazard ratio 0.96, 0.94-0.99; Fine-Gray subdistribution hazard ratio 0.96, 0.94-0.98). With fewer than 11 in-hospital deaths, the two models necessarily agree. The proportional-hazards assumption was violated for the exposure term (Schoenfeld test $P < 0.001$; global $P < 0.001$), so the single hazard ratio is not an adequate summary; in post hoc models, the association was concentrated early after surgery: with a time-varying coefficient (exposure × log time), the hazard ratio for discharge per 10 minutes was 0.85 (0.81-0.90) on day 2, 0.93 (0.90-0.96) on day 5, and 0.99 (0.97-1.02) on day 10; in a piecewise model it was 0.84 (0.79-0.89) for days 0-5, 0.99 (0.96-1.02) for days 5-10, and 1.01 (0.97-1.05) after day 10. Intraoperative blood loss was recorded for 579 surgeries (79.3%), below the pre-set 80% threshold, so the planned adjustment was not performed; intraoperative transfusion could not be reliably identified (fewer than 11 surgeries had an intraoperative record). Only 174 surgeries (23.8%) had PRE-OP readings at least 2 hours before operating-room entry, so the exploratory relative-threshold reanalysis was not performed. The negative-control exposure is reported in Supplement S4.5.

In post hoc analyses of the outcome definition added during pre-submission review, the OR per 10 minutes was 1.10 (1.04-1.16) after excluding the 14 hepatobiliary surgeries and 1.10 (1.03-1.17) with the 90th percentile as the threshold (76 events; overall spline $P = 0.019$); for log postoperative length of stay among survivors, each additional 10 minutes was associated with a 3% longer geometric mean stay (ratio 1.03, 1.01-1.04).

In the post hoc analyses of exposure construction added during pre-submission review, the OR per 10 minutes was 1.11 (1.05-1.17) with the monitor chosen at each time point, 1.11 (1.03-1.19) in the 502 surgeries with at least 95% coverage, 1.10 (1.04-1.17) and 1.10 (1.04-1.16) with carry-forward limits of 10 and 5 minutes, 1.09 (1.02-1.16) when each reading counted for 1 minute, and 1.10 (1.04-1.17) with the anaesthesia time window; the overall spline test P ranged from 0.002 to 0.029 (Supplement S4.6).

#### *Supplementary analyses*

##### Measurement error introduced by processing

In the Module A populations, sparse sampling (D1 and D2) mainly re-ranked patients, with little systematic shift (signed error +0.27 and +0.45 minutes in MOVER; −0.42 and −0.15 minutes in VitalDB, on time observed under both series). Five-minute medians (D3) systematically underestimated exposure (−6.0 minutes in MOVER and −2.5 minutes in VitalDB; mean absolute error 6.8 and 3.6 minutes), and the error grew with exposure.

Under D3, most of the lost minutes came from episodes shorter than 3 minutes (67% in MOVER and 82% in VitalDB), and 7.8% (MOVER) and 7.0% (VitalDB) of patients were classified on the other side of a 15-minute cut-off. In the full arterial-line populations of both databases (exposure data only), the direction and sources of error were the same, with smaller magnitudes (D3: −3.9 minutes in MOVER, −2.1 minutes in VitalDB; episodes shorter than 3 minutes accounted for 65% and 83% of lost minutes) (Supplement S5.3).

#### Module A: association under processed exposures

The reference ORs per 10 minutes were 1.08 in MOVER and 1.06 in VitalDB. For the primary estimand, the ratio of ORs under D3 to the reference was 0.995 (95% CI 0.984–1.004) in MOVER and 0.997 (0.984–1.010) in VitalDB; both met the pre-specified criterion for a negligible change (Table S4.2b). For the secondary versions in MOVER, sparse sampling produced small but detectable changes: 0.9987 (0.9970–0.9997) for D1 and 0.9961 (0.9916–0.9994) for D2, classified as "changed" because the CIs excluded 1, although both lay within 0.95–1.05. All other ratios, in both cohorts, met the criterion for a negligible change. Version-minus-reference differences in the average risk difference per 10 minutes ranged from −0.09 to +0.04 percentage points. In contrast, the OR for $\geq 15$ versus $< 15$ minutes varied across versions and phases (MOVER reference 1.25, processed versions 1.06–1.37; VitalDB reference 1.09, processed versions 1.05–1.42; point estimates only, as pre-specified).

Post hoc, we note that the pre-specified margin was lenient for effects of this size: with ORs of 1.06–1.08 per 10 minutes, the ratio would leave 0.95–1.05 only if the log OR were attenuated by more than about 67% in MOVER and 88% in VitalDB. Expressed as the attenuation of the log OR (Module E, E5), the CIs were compatible with D3 changing the MOVER log OR by between −44% and +7% ($\kappa$ 0.936, 95% CI 0.563–1.069); in VitalDB $\kappa$ was not estimable because the reference OR's CI included 1.

#### Module B: replication in VitalDB

In the VitalDB primary population ($n = 1{,}326$; 339 events), the overall spline test was not significant ($P = 0.358$; non-linearity $P = 0.859$); the linear OR per 10 minutes was 1.05

(0.98–1.12). With the common minimal model, the OR was 1.06 (0.99–1.13) in VitalDB and 1.10 (1.04–1.17) in MOVER; the ratio was 0.957 (0.878–1.042). The pre-specified classification was "inconclusive": same direction, with a VitalDB CI (0.99–1.13) that included both 1 and the MOVER estimate of 1.10. The estimate was similar in the secondary population ($n = 1,572$; OR 1.06, 1.00–1.12; spline $P = 0.157$), in all alternative populations (ORs 1.05; spline P 0.34–0.40), without ASA class (full models: VitalDB 1.05, MOVER 1.11; common minimal models: ratio 0.953, 0.875–1.038), and with adjustment for preoperative haemoglobin and creatinine (1.05). It was slightly smaller after adjustment for intraoperative blood loss ($n = 1,013$; 1.03, 0.96–1.10), which may be a confounder or a mediator, or for transfusion and vasopressors (1.03, 0.95–1.10), which were pre-specified as possible mediators. In the 384-specification curve, VitalDB showed a median OR per SD of 1.12 (null-distribution $P = 0.125$), 82 significant specifications ($P = 0.028$) and a combined Z of 18.6 ($P = 0.084$); the corresponding MOVER subset gave 1.32 ($P = 0.013$), 116 ($P = 0.009$) and 29.9 ($P = 0.007$). All 116 significant MOVER specifications fell within this subset, so its summaries were stronger than those of all 576 specifications reported above.

#### Module E: comparison on clinically used scales

The support rule was met for 30 and 60 minutes in both cohorts. For the primary contrast (D3, 60 versus 15 minutes), the ratio of ORs was 1.050 (0.877–1.250) in MOVER and 0.979 (0.903–1.061) in VitalDB (Table S4.2b; Supplementary Figure S5.6a). Both were inconclusive under the primary margin, as anticipated in the plan; under the sensitivity margin, the VitalDB result met the criterion for practical equivalence and the MOVER result remained inconclusive. All 18 ratios had CIs that included 1. Three-minute sampling (D1) met the criterion for practical equivalence in both cohorts at both comparison points (MOVER 60 versus 15 minutes: 0.993, 0.960–1.025; VitalDB: 1.005, 0.968–1.042). Five-minute sampling (D2) was inconclusive under the primary margin and practically equivalent under the sensitivity margin.

Under the reference series, the standardised risk of prolonged stay was 4.0 percentage points higher at 60 than at 15 minutes in MOVER (−3.1 to 12.3) and 4.8 points higher in VitalDB (−2.4 to 13.3); the version-minus-reference differences in this risk difference were small (D3: +0.95 points, −2.11 to 3.71, in MOVER; −0.37, −2.04 to 1.14, in VitalDB) but inconclusive against the ±1 percentage-point margin for D3 and D4. The largest difference between the D3 and reference log-OR curves between 0 and 60 minutes was 0.078 (0.013–0.272) in MOVER and 0.064 (0.018–0.164) in VitalDB. On the per-10-minute scale, the attenuation of the log OR in MOVER was 0.983 (0.970–0.991) for D1 and 0.950 (0.925–0.973) for D2. Knots placed at each version's own quantiles gave similar ratios (Supplementary Table S5.5h).

**Table S4.2b. Measurement processing and the estimated association (Module A and Module E)**

| Version | MOVER (n = 320): ratio of ORs per 10 min [A] | MOVER: ratio of ORs, 60 vs 15 min [E1] | VitalDB (n = 738): ratio of ORs per 10 min [A] | VitalDB: ratio of ORs, 60 vs 15 min [E1] |
| --- | --- | --- | --- | --- |
| D1, every 3 min | 0.9987 (0.9970–0.9997) changed† | 0.993 (0.960–1.025) equivalent | 1.001 (0.994–1.009) negligible | 1.005 (0.968–1.042) equivalent |
| D2, every 5 min | 0.9961 (0.9916–0.9994) changed† | 1.004 (0.948–1.061) inconclusive‡ | 1.000 (0.991–1.009) negligible | 0.997 (0.949–1.041) inconclusive‡ |
| **D3, 5-min median (primary)** | **0.995 (0.984–1.004) negligible** | **1.050 (0.877–1.250) inconclusive** | **0.997 (0.984–1.010) negligible** | **0.979 (0.903–1.061) inconclusive‡** |
| D4, D3 + percentile binning | 0.995 (0.984–1.004) negligible | 1.047 (0.874–1.246) inconclusive | 0.998 (0.985–1.012) negligible | 0.985 (0.898–1.077) inconclusive |
| R1, per-minute (VitalDB only) | — | — | 1.002 (0.995–1.009) negligible | 1.010 (0.974–1.043) equivalent |

Ratios are processed version / reference, averaged over phases, with 95% CIs from 2,000 paired bootstrap resamples. Reference ORs per 10 minutes: MOVER 1.08, VitalDB 1.06. [A] Version 1.1 rule: changed (CI excludes 1); negligible (CI includes 1 and lies within 0.95–1.05); otherwise inconclusive. [E1] Version 2.0 rule with primary margin 0.95–1.05: equivalent = no difference detected and CI within the margin. † CI excludes 1 but lies within 0.95–1.05. ‡ Practically equivalent under the sensitivity margin (0.90–1.11).

##### Module H: comparison of hypotension metrics

No metric met the pre-specified criteria for being preferred in any population, and no preference was replicated (Table S4.2c). In both primary populations and both secondary populations, the metric with the lowest AIC was a measure of depth: minutes below 55 mmHg in the MOVER arterial-line population (H5; OR per IQR of 8 minutes 1.42, 1.13–

1.80; ΔAIC −3.3; lowest AIC in 61% of resamples) and area under 65 mmHg in the other three (VitalDB arterial-line population: OR per IQR 1.14, 0.99–1.32; ΔAIC −1.6; 23%). Cumulative minutes below 65 mmHg (H1) was within 2 AIC units of the best metric in two of the four populations (the VitalDB arterial-line population and the main MOVER cohort). The results nearest to the criteria for preference were minutes below 55 mmHg in the MOVER arterial-line population (above) and area under 65 mmHg in the VitalDB primary cohort (ΔAIC −3.7; lowest AIC in 49% of resamples; likelihood-ratio $P = 0.033$ for adding it to cumulative minutes). Metrics restricted to brief episodes (H6) or to the first 30 minutes of monitoring (H8), and the log-transformed exposure (H3), fitted less well than cumulative minutes in the MOVER arterial-line population (ΔAIC +4.6, +5.2 and +3.6), where adding cumulative minutes to each improved fit (likelihood-ratio $P = 0.024$, 0.022 and 0.049), and slightly worse in the VitalDB arterial-line population (ΔAIC +0.7 to +1.4). C statistics differed little between metrics (MOVER arterial-line population 0.751–0.765; VitalDB 0.694–0.701).

#### Table S4.2c. Comparison of hypotension metrics (Module H)

| Metric | MOVER arterial-line (n = 320, 104 events): OR per IQR | ΔAIC | Lowest AIC (% of resamples) | VitalDB arterial-line (n = 738, 219 events): OR per IQR | ΔAIC | Lowest AIC (%) |
|---|---|---|---|---|---|---|
| H1 Cumulative minutes < 65 | 1.41 (1.07–1.85) | 0 | 4.2 | 1.11 (0.95–1.30) | 0 | 1.8 |
| H2 Minutes beyond 15 | 1.33 (1.06–1.67) | −0.09 | 12.6 | 1.06 (0.98–1.15) | −0.13 | 8.1 |
| H3 log(1 + minutes) | 1.43 (0.89–2.30) | 3.60 | 1.3 | 1.16 (0.89–1.51) | 0.71 | 7.8 |
| H4 Area under 65 mmHg | 1.45 (1.11–1.89) | −1.60 | 8.7 | 1.14 (0.99–1.32) | −1.63 | 23.2 |
| H5 Minutes < 55 | 1.42 (1.13–1.80) | −3.30 | 61.2 | 1.10 (0.99–1.22) | −1.55 | 33.7 |
| H6 Minutes in episodes < 3 min | 1.22 (0.86–1.75) | 4.64 | 1.1 | 1.06 (0.90–1.25) | 1.35 | 6.6 |
| H7 Minutes in episodes ≥ 10 min | 1.17 (1.02–1.34) | 0.87 | 10.2 | 1.14 (0.93–1.38)§ | 0.24 | 12.8 |
| H8 Minutes < 65 in first 30 min of monitoring | 1.12 (0.85–1.46) | 5.23 | 0.9 | 1.08 (0.87–1.35) | 1.33 | 6.0 |

ΔAIC is the AIC of the metric's model minus that of the H1 model (negative values indicate better fit). Lowest AIC: proportion of 2,000 bootstrap resamples in which the metric had the lowest AIC among the eight. Pre-specified rule: preferred if ΔAIC ≤ −4 and lowest AIC in ≥ 70% of resamples; no metric met it. § IQR was 0; OR per 10 minutes. Results in the main MOVER cohort (n = 730) and the VitalDB primary cohort (H1–H5) are in Supplementary Table S5.5a.

#### Module I: association within tumour types

The interaction between exposure and tumour type was not significant in MOVER ($P = 0.99$, 3 df) or VitalDB ($P = 0.089$, 2 df), and the pre-specified rule gave "no consistent heterogeneity" (Supplementary Figure S5.6b). In MOVER, the OR per 10 minutes was 1.10 (0.99–1.22) for colorectal, 1.11 (1.03–1.19) for pancreatic and 1.06 (0.76–1.48) for gastric resections; for oesophageal resections, present only in MOVER, it was 1.07 (0.80–1.42). In VitalDB it was 0.99 (0.89–1.10) for colorectal, 1.15 (1.03–1.28) for gastric and 1.00 (0.89–1.13) for pancreatic resections. The groups with the highest and lowest ORs were not in the same order in the two cohorts.

#### Sensitivity models without case duration or ASA class

Removing ASA class from the full model hardly changed the estimates (MOVER OR per 10 minutes 1.11, 1.05–1.17; VitalDB 1.05, 0.98–1.12). Removing log case duration increased them in both cohorts: in MOVER from 1.10 (1.04–1.17) to 1.17 (1.10–1.23), and in VitalDB from 1.05 (0.98–1.12) to 1.15 (1.08–1.22), where the overall spline test changed from $P = 0.358$ to $P < 0.001$.

#### Module F: simulation study

All 64 scenarios were completed with 1,000 replicates each; model failures were rare (26–28 of 64,000 replicates per method and version). The cap on $\beta$ bound in 10 scenarios (M7 in all populations except P2, achieved OR 1.065–1.099; M5 in P3 and P3s, 1.090, and in P1 at the 1.25 target, 1.149). Under no effect (M0), the true ratio was 1.000 for every version, coverage was 0.942–0.980, and the version 1.1 rule declared a change in 2.3%–5.6% of replicates.

Unless stated otherwise, the ranges below refer to D3 in the main scenarios (OR 1.10, covariate effects as specified); all scenarios are reported in Supplementary Table S5.5b. With five-minute medians, the true attenuation of the log OR was small under every mechanism except brief episodes: $\kappa$ was 0.92–1.06 under M1–M4, M6 and M7 (Figure S4.8d). When the harmful component was minutes in episodes shorter than 3 minutes (M5), $\kappa$ was 0.78–0.92, an attenuation of 8%–22% (0.78–0.91 at an OR of 1.25). Because the ORs were small, even this attenuation changed the per-10-minute OR by less than 3%

(true ratios 0.974–0.992, including the OR 1.25 scenarios), so no scenario had a true ratio outside the version 1.1 margin of 0.95–1.05. On the attenuation scale, where the true $\kappa$ was below 0.90, the version 1.1 rule declared a negligible change in 15% of replicates in P1 (n = 320; 13% with $\gamma = 0$) and 28% in P4s (n = 750) at an OR of 1.10, and in 1.5% and 3.9% at an OR of 1.25; in the full populations and in P3s, where the samples were larger or the attenuation greater, it did so in fewer than 0.1% of replicates. Conversely, across all P1 scenarios the rule declared three- and five-minute sampling (D1, D2) "changed" in 39%–98% and 58%–100% of replicates, although the true per-10-minute ratios were 0.988–0.999; across all scenarios with a true ratio within 0.99–1.01, 42% of replicates were declared changed. For the ≥ 15-minute dichotomised exposure, the true ratio under D3 ranged from 0.85 to 1.07 across mechanisms, and coverage was 0.922–0.966 across all versions and scenarios.

Under M1, five-minute medians retained 93%–98% of the information on the association (RE_lin 0.933–0.984), and under M5 70%–90% (0.703–0.903; lowest 0.692 across all scenarios), the lowest of all mechanisms in every population. The prediction from the regression-calibration factor matched the true ratio closely under M1 (absolute error ≤ 0.003) but predicted almost no change under M5 (error up to 0.025). For the spline contrast of 60 versus 15 minutes, the true D3 ratio was 0.98–1.06 under M1, M2, M4 and M6 and 0.83–0.96 under M3, M5 and M7 (down to 0.76 for M5 at an OR of 1.25); at the sample sizes of Module A (P1 and P2), this comparison was inconclusive in 62%–95% of replicates under the mechanisms with an effect and never met the criterion for practical equivalence. Sandwich and 500-resample bootstrap CIs had similar coverage in the validation scenarios (0.97–0.99 and 0.95–0.99). The Monte Carlo error of the true values was at most 9.5% of the empirical SE: negligible for coverage but comparable to or larger than the Monte Carlo SE of bias, so small estimated biases are not interpreted.

##### *Post hoc and exploratory analyses after the registered plans*

###### Vasopressors and robustness (post hoc)

Of the 730 MOVER patients, 593 (81.2%) received a vasopressor, mostly as boluses; 85 (11.6%) received an infusion, which was phenylephrine in 75. The association was similar in patients without and with a vasopressor infusion (OR per 10 minutes 1.10, 95%

CI 1.03–1.18, 147 events; and 1.10, 1.00–1.20, 36 events; P for interaction = 0.905). In VitalDB, excluding the 58 patients who received intraoperative transfusion changed the estimate little (OR 1.03, 0.96–1.11). In the longest third of cases, the OR per 10 minutes was 1.12 in both databases (MOVER 1.12, 1.05–1.19, reported above; VitalDB 1.12, 1.03–1.21), whereas estimates in shorter cases were imprecise (P for interaction = 0.075 and 0.110). TWA65 was associated with the outcome in MOVER (pre-specified; OR per IQR of 0.41 mmHg 1.25, 1.10–1.43) and less clearly in VitalDB (OR per IQR of 0.58 mmHg 1.12, 0.99–1.27). Among MOVER survivors, each additional 60 minutes with MAP below 65 mmHg was associated with a 16% longer geometric mean postoperative stay (ratio 1.164, 1.058–1.281), which, applied to the median stay of 4.1 days, illustrates roughly 0.7 days (an illustration, not an estimate of the mean increase); the corresponding ratio in VitalDB was 1.056 (0.975–1.144) (Supplement S6.1).

#### Clinical translation (post hoc)

Because prolonged stay is defined relative to each procedure's own 75th percentile, predicted probabilities express the chance of an unusually long stay for that procedure rather than the absolute length of stay. For reference patient A, the predicted probability of prolonged stay was 13.5% (7.4–23.3) with no hypotension and 19.3% (10.1–33.8) with 60 minutes (risk difference 5.8 percentage points, −3.3 to 14.9); for reference patient B it was 8.8% (3.5–20.1) and 12.8% (6.0–25.4). If the association were causal, capping every patient's exposure at 15 minutes would correspond to 2.3 fewer prolonged stays per 100 patients (95% CI 0.8–4.1; potential impact fraction 9.4%), capping it at 30 minutes to 1.9 (0.8–3.3), truncating every episode at 5 minutes to 1.1 (0.4–1.8), and eliminating hypotension to 2.8 (−1.4 to 6.8); in VitalDB all these figures were smaller and their CIs included 0 (Supplement S6.2). For reference patient A, the model-based net probability of discharge by postoperative day 4, with deaths censored, was 74.1% (64.7–81.0) with no hypotension, 55.2% (45.2–63.4) with 30 minutes and 38.0% (25.8–48.2) with 60 minutes in the piecewise model; the proportional-hazards model, which assumes a constant effect, gave smaller differences (68.5%, 64.3% and 60.0%). These time-to-event figures depend strongly on the model and should be read as illustrating direction rather than size: for the same patient, whose procedure's 75th-percentile stay is 5.0 days, the piecewise model implied that 52.5% would still be in hospital after day 5 with 60 minutes and 16.2% with none, whereas the logistic model gave 19.3% and 13.5% for prolonged stay; moreover, case duration, procedure, approach, ASA class and anaemia also departed from proportional hazards but were given constant effects.

In MOVER, hypotension episodes were short (median 2 minutes; 90th percentile 8 minutes; in VitalDB, median 3 minutes), and 30.8% of all minutes below 65 mmHg occurred in episodes of at least 10 minutes. The burden was concentrated in pancreatic resections (median 36 minutes, IQR 13–67; 55.4% with more than 30 minutes), open procedures (median 20 minutes) and the longest third of cases (median 33 minutes), compared with a median of 6 minutes in colorectal resections. In the MOVER arterial-line population, 55.6% of surgeries had 15 minutes or more below 65 mmHg with full-resolution data and 49.7% after five-minute median processing (net change −5.9 percentage points; −9.4 to −5.9 across window starts); the two indicators based on MAP below 55 mmHg also flagged fewer cases after processing (−3.4 and −5.0 points) (Supplement S6.2).

#### Harder outcomes (post hoc, with exploratory additions)

A further procedure recorded during the index admission (reoperation) occurred in 78 patients (10.7%), or 51 (7.0%) when minor procedures were excluded; non-home discharge as defined in the post hoc plan occurred in [masked] survivors, and the composite outcome in [masked] patients [each fewer than 11 below the counts with the pre-specified classification given below]. Each additional 10 minutes below 65 mmHg was associated with reoperation (any, OR 1.07, 1.00–1.14, spline $P = 0.066$; excluding minor procedures, 1.12, 1.04–1.20), with non-home discharge (1.12, 1.05–1.21, with the full model; the pre-specified secondary analysis with the reduced model gave 1.11, 1.05–1.18) and with the composite (1.08, 1.02–1.14) (Supplement S6.3). In exploratory analyses, return to the operating room for an operative procedure (29 patients, 4.0%) was also associated with the exposure (Firth OR 1.14, 1.04–1.23), and, if the association were causal, capping exposure at 15 minutes would correspond to 2.1 fewer non-home discharges (0.9–3.5) and 2.7 fewer composite events (1.0–4.4) per 100 patients; these exploratory analyses, and the comparisons below, used the pre-specified classification of non-home discharge (64 events; composite, 128 events). Acute kidney injury occurred in 17 of 120 evaluable MOVER patients and 25 of 1,223 evaluable VitalDB patients, too few to be modelled.

#### Which minutes, and is there a threshold? (exploratory)

Of all minutes below 65 mmHg in MOVER, 46.4% occurred in episodes without vasopressor treatment, 22.5% before the first dose in treated episodes and 31.2% after it. The three components had similar associations with prolonged stay (OR per 10 minutes 1.07, 0.95–1.21; 1.12, 0.87–1.45; and 1.13, 0.92–1.40), and separating them did not improve fit (likelihood-ratio $P = 0.891$), so by the pre-specified reading the decomposition added no information. The estimate for minutes in the induction period was imprecise (OR per 10 minutes 0.86, 0.53–1.40) and did not differ significantly from that for the remaining minutes (1.11, 1.05–1.17; $P = 0.314$). The speed of treatment, postoperative hypotension, blood loss, fluid volume and urine output were not associated with the outcome, and adding them left the exposure estimate essentially unchanged; phenylephrine and ephedrine doses were associated with the outcome (OR per IQR 1.09, 1.03–1.16, and 1.35, 1.14–1.60) and reduced the exposure estimate from 1.10 to 1.08. There was no evidence of effect modification by ASA class, age, approach or arterial monitoring (interaction P 0.21–0.74) (Supplement S6.4).

In the three-segment model for the primary outcome, the ORs per 10 minutes were 1.18 (0.75–1.86) for 0–15 minutes, 0.89 (0.55–1.44) for 15–30 minutes and 1.13 (1.04–1.22) beyond 30 minutes; the slopes did not differ ($P = 0.646$), and the model fitted worse than a straight line (ΔAIC +3.1). Results were similar with alternative breakpoints (P 0.66–0.72) and in VitalDB (P 0.59–0.76; ΔAIC +2.9 to +3.4). For non-home discharge and the composite, the steepest segment was 15–30 minutes (OR 2.40, 1.14–5.06, and 1.60, 0.96–2.66) and the slope beyond 30 minutes was flatter (1.06 and 1.03), but the slopes did not differ significantly ($P = 0.064$ and 0.089). In spline models for these outcomes, the contrast of 15 versus 0 minutes was larger (for example, OR 1.75, 1.09–2.82, for non-home discharge); because the spline has a knot at 1 minute, this contrast mainly reflects the difference between no hypotension and any hypotension, which may be confounded, and does not show risk within the first 15 minutes. By the pre-specified reading, the data did not support risk concentrated beyond 30 minutes (Supplement S6.3–S6.4).

##### Continuous minutes versus a 15-minute threshold (post hoc)

For the primary outcome in MOVER, an indicator of 15 minutes or more (284 patients, 38.9%) fitted worse than continuous minutes ($\Delta$AIC +10.6; OR 1.27, 0.83–1.94), as did an indicator of 30 minutes or more ($\Delta$AIC +10.0), and adding the 15-minute indicator to continuous minutes did not improve fit (OR 0.81, 0.49–1.36; likelihood-ratio $P = 0.43$). In VitalDB, neither indicator fitted better than continuous minutes ($\Delta$AIC +1.3 and +1.5; $P = 0.93$ for adding the 15-minute indicator). For non-home discharge, the 15-minute indicator fitted worse than continuous minutes ($\Delta$AIC +3.0), and for the composite it was indistinguishable from them (+1.6); in neither did it add significant information to continuous minutes ($P = 0.15$ and 0.22). The 30-minute indicator was indistinguishable from continuous minutes for non-home discharge ($\Delta$AIC −1.9) and fitted better for the composite (−4.6); with 64 and 128 events and several comparisons, this is a hint rather than a finding (Supplement S6.5).

---

### A4. Language of internal reports and study history up to draft v3a (draft v4 S3.6 and S3.7)

#### S3.6 Language of internal reports

Supplement S1.2 (the deviation log), S7–S9 and the code excerpts in S12 reproduce internal records written in Chinese. For this draft they were translated into English, using a glossary that keeps terms consistent with the main text. A scripted check confirmed that every line and every section of each translation contains exactly the same numbers as the Chinese original and that no Chinese text remains; the Chinese originals are kept unchanged in the project repository. In the code excerpts of S12, Chinese category labels and comments were translated; the code in the repository uses the original labels. Numbers in S7–S9 are exact counts (the internal output convention of showing counts 1–10 as <11 is not applied); the reports in S8.2 and S9.2 were regenerated with exact counts by their original scripts, and the bootstrap in S9.2 was rerun with the same seed and reproduced the registered results.

#### S3.7 Registration, code freezes and repeated runs up to draft v3a

*Historical record, written on 21 October 2026 (draft v3a); retained verbatim.*

| Stage | Registration | Code freeze (tag, commit) | Real-outcome runs (tag, commit) |
| --- | --- | --- | --- |
| Primary analysis (MOVER) | Not registered; protocol and code committed to a local git repository before the exposure-outcome association was examined (commit 1d6ebee, 2026-10-09) | — | Final reviewed state: tag v2-post-review-r1 (bf49b04) |
| Version 1.1: Modules A–D | Open Science Framework, https://osf.io/4dp58 (2026-10-11) | u-prereal-freeze (code 8c3a057; tag on 7d661b2); u-prereal-freeze-r2 (5fcf9e0) | u-real-r1 (3c5f9fc), 2026-10-11 |
| Version 2.0: Modules E, F, H, I and two sensitivity models | Open Science Framework, https://osf.io/dujma (2026-10-14 16:58) | u2-prereal-freeze-r1 (945e7e7); u2-prereal-freeze-r2 (18e2013); after registration, u2-postreg-fix-r1 (49afa90) | u2-real-r1 (eef5baf): Modules E, H, I and the sensitivity models, 2026-10-14; u2-sim-r1 (d3e33c7): Module F, completed 2026-10-16 |

Both registrations are embargoed until publication. Before each registration, association code was run only with outcomes randomly permuted across patients (numerical output masked) or with simulated outcomes, and a software guard blocked real outcomes unless a stage-specific authorisation was set in the running process. In version 1.1, all point estimates were recomputed in a new process and agreed with the main run (differences of at most 1e-10). Every real-outcome analysis of version 2.0 was run twice in independent R processes, and results were accepted only if the saved full-precision results of the two runs were identical. In Module F, every saved file was read back and compared after writing, and one chunk per scenario was re-run in a new process; all 64 scenarios reproduced exactly. Changes after each freeze and all other deviations are listed, with dates and timing relative to the results, in Supplement S1.

### A5. Internal reports of the confirmation analyses: U29, U29b and U29c

The U29 report is reproduced in Supplement S10.1, S11.1 and S12.1; the U29b and U29c reports, moved from Supplement S11.2 and S12.2, are in A12.17 and A12.18.

### A6. Sensitivity of the bootstrap intervals (U29d)

*Historical record, written on 24 October 2026; retained verbatim.*

**Module L: sensitivity of the bootstrap intervals (U29d, post hoc; plan protocol/U29d_plan.md, tag u29d-plan-r1).** The registered results are unchanged; tag v3-real-r1 remains authoritative.

Method A: fractional-random-weight bootstrap (weights n × Dirichlet(1, …, 1); 2,000 replicates; same models, same seeds). Method B (VitalDB only): ASA collapsed to 1–2 and 3–5, ordinary bootstrap (2,000 replicates, same seeds); its point estimates differ from the registered ones because the model differs. Differences are method minus registered, in percentage points for risks and in OR units for odds ratios; no equivalence margin is used. Failures are counts of resamples (out of 2,000), not patients.

**Confirmation cohort (population C), primary contrast**

| Group | Registered: risk, % (95% CI); failures | Method A: 95% CI; failures | A minus registered, lower / upper (pp) |
| --- | --- | --- | --- |
| Concordant not flagged (n = 1,165, events 219) | 22.4 (20.1–24.8); 0 | 19.9–25.0; 0 | -0.2 / +0.2 |
| Concordant flagged (n = 479, events 194) | 30.6 (26.9–34.5); 0 | 26.9–34.5; 0 | +0.0 / +0.0 |
| Flagged only under the reference rule (n = 37, events <11) | not reported (<40 patients or <10 events); 0 | —; 0 | — |
| Flagged only under the comparison rule (n = 9, events <11) | not reported (<40 patients or <10 events); 0 | —; 0 | — |

| Quantity | Registered: OR (95% CI); failures | Method A: 95% CI; failures | A minus registered, lower / upper |
| --- | --- | --- | --- |
| OR, reference flag | 1.54 (1.18–2.01); 0 | 1.18–2.01; 0 | +0.01 / +0.00 |
| OR, comparison flag | 1.71 (1.30–2.25); 0 | 1.33–2.24; 0 | +0.03 / -0.01 |
| Ratio of ORs (comparison / | 1.11 (1.00–1.23); 0 | 1.01–1.24; 0 | +0.01 / +0.01 |

| Quantity | Registered: OR (95% CI); failures | Method A: 95% CI; failures | A minus registered, lower / upper |
| --- | --- | --- | --- |
| reference) | | | |

*Glm warnings about non-integer successes under fractional weights (expected; not failures): 2,000 fits for the standardised risks and 4,000 fits for the flag ORs.*

#### Confirmation cohort (population C), secondary contrast

| Group | Registered: risk, % (95% CI); failures | Method A: 95% CI; failures | A minus registered, lower / upper (pp) |
| --- | --- | --- | --- |
| Concordant not flagged (n = 283, events 74) | 31.9 (26.8–37.3); 112 | 26.5–37.6; 0 | -0.3 / +0.3 |
| Concordant flagged (n = 183, events masked) | 45.4 (38.9–52.4); 112 | 38.9–52.8; 0 | -0.0 / +0.4 |
| Flagged only under the reference rule (n = 65, events 33) | 46.5 (36.1–56.8); 112 | 35.7–57.4; 0 | -0.4 / +0.6 |
| Flagged only under the comparison rule (n = 3, events <11) | not reported (<40 patients or <10 events); 112 | —; 0 | — |

| Quantity | Registered: OR (95% CI); failures | Method A: 95% CI; failures | A minus registered, lower / upper |
| --- | --- | --- | --- |
| OR, reference flag | 2.05 (1.33–3.29); 0 | 1.37–3.22; 0 | +0.04 / -0.08 |
| OR, comparison flag | 1.71 (1.10–2.79); 0 | 1.13–2.69; 0 | +0.03 / -0.09 |
| Ratio of ORs (comparison / reference) | 0.83 (0.59–1.15); 0 | 0.60–1.13; 0 | +0.01 / -0.02 |

*Glm warnings about non-integer successes under fractional weights (expected; not failures): 2,000 fits for the standardised risks and 4,000 fits for the flag ORs.*

#### Discovery cohort (R0), primary contrast

| Group | Registered: risk, % (95% CI); failures | Method A: 95% CI; failures | A minus registered, lower / upper (pp) |
| --- | --- | --- | --- |
| Concordant not flagged (n = 453, events 95) | 25.1 (21.2–29.4); 4 | 21.1–29.7; 1 | -0.2 / +0.4 |
| Concordant flagged (n = 259, events 83) | 24.8 (20.1–30.1); 4 | 19.8–30.0; 1 | -0.3 / -0.1 |
| Flagged only under the reference rule (n = 12, events <11) | not reported (<40 patients or <10 events); 4 | —; 1 | — |
| Flagged only under the comparison rule (n = 6, events <11) | not reported (<40 patients or <10 events); 4 | —; 1 | — |

| Quantity | Registered: OR (95% CI); failures | Method A: 95% CI; failures | A minus registered, lower / upper |
| --- | --- | --- | --- |
| OR, reference flag | 0.95 (0.63–1.45); 0 | 0.61–1.42; 0 | -0.01 / -0.03 |
| OR, comparison flag | 1.01 (0.66–1.56); 0 | 0.65–1.55; 0 | -0.00 / -0.01 |
| Ratio of ORs (comparison / reference) | 1.06 (0.91–1.23); 0 | 0.92–1.23; 0 | +0.01 / -0.00 |

*Glm warnings about non-integer successes under fractional weights (expected; not failures): 2,000 fits for the standardised risks and 4,000 fits for the flag ORs.*

##### Discovery cohort (R0), secondary contrast

| Group | Registered: risk, % (95% CI); failures | Method A: 95% CI; failures | A minus registered, lower / upper (pp) |
| --- | --- | --- | --- |
| Concordant not flagged (n = 139, events 39) | 33.6 (25.5–41.9); 0 | 25.7–42.4; 0 | +0.2 / +0.5 |
| Concordant flagged (n = 148, events masked) | 33.0 (26.1–40.7); 0 | 26.2–40.7; 0 | +0.2 / +0.0 |
| Flagged only under the reference rule (n = 33, events <11) | not reported (<40 patients or <10 events); 0 | —; 0 | — |

| Quantity | Registered: OR (95% CI); failures | Method A: 95% CI; failures | A minus registered, lower / upper |
| --- | --- | --- | --- |
| OR, reference flag | 0.91 (0.49–1.61); 0 | 0.53–1.59; 0 | +0.04 / -0.02 |
| OR, comparison flag | 1.07 (0.61–1.86); 0 | 0.63–1.80; 0 | +0.02 / -0.06 |
| Ratio of ORs (comparison / reference) | 1.18 (0.78–1.72); 0 | 0.79–1.72; 0 | +0.01 / +0.00 |

*Glm warnings about non-integer successes under fractional weights (expected; not failures): 2,000 fits for the standardised risks and 4,000 fits for the flag ORs.*

##### VitalDB, primary contrast

| Group | Registered: risk, % (95% CI); failures | Method A: 95% CI; failures | Method B: risk, % (95% CI); failures | A minus registered, lower / upper (pp) | B minus registered, lower / upper (pp) |
| --- | --- | --- | --- | --- | --- |
| Concordant not flagged (n = 844, events 187) | 24.8 (21.9–27.9); 279 | 21.9–27.8; 0 | 24.8 (21.9–27.9); 1 | -0.0 / -0.1 | +0.0 / +0.0 |
| Concordant flagged (n = 452, events 141) | 26.3 (22.5–30.1); 279 | 22.4–30.3; 0 | 26.3 (22.4–30.1); 1 | -0.1 / +0.2 | -0.1 / -0.1 |
| Flagged only under the reference rule (n = 22, events 9) | not reported (<40 patients or <10 events); 279 | —; 0 | not reported; 1 | — | — |
| Flagged only under the comparison rule | not reported (<40 patients or <10 | —; 0 | not reported; 1 | — | — |

| Group | Registered: risk, % (95% CI); failures | Method A: 95% CI; failures | Method B: risk, % (95% CI); failures | A minus registered, lower / upper (pp) | B minus registered, lower / upper (pp) |
| --- | --- | --- | --- | --- | --- |
| (n = 8, events 2) | events); 279 | | | | |

| Quantity | Registered: OR (95% CI); failures | Method A: 95% CI; failures | Method B: OR (95% CI); failures | A minus registered, lower / upper | B minus registered, lower / upper |
| --- | --- | --- | --- | --- | --- |
| OR, reference flag | 1.13 (0.84–1.50); 245 | 0.85–1.51; 0 | 1.12 (0.84–1.50); 0 | +0.01 / +0.02 | +0.00 / +0.00 |
| OR, comparison flag | 1.06 (0.78–1.40); 245 | 0.79–1.41; 0 | 1.06 (0.78–1.39); 0 | +0.01 / +0.01 | +0.01 / -0.01 |
| Ratio of ORs (comparison / reference) | 0.94 (0.84–1.05); 245 | 0.84–1.04; 0 | 0.94 (0.84–1.05); 0 | -0.00 / -0.01 | -0.00 / +0.00 |

*Glm warnings about non-integer successes under fractional weights (expected; not failures): 2,000 fits for the standardised risks and 4,000 fits for the flag ORs.*

#### VitalDB, secondary contrast

| Group | Registered: risk, % (95% CI); failures | Method A: 95% CI; failures | Method B: risk, % (95% CI); failures | A minus registered, lower / upper (pp) | B minus registered, lower / upper (pp) |
| --- | --- | --- | --- | --- | --- |
| Concordant not flagged (n = 437, events 113) | 29.0 (25.0–33.6); 745 | 24.7–33.7; 0 | 29.0 (24.9–33.4); 9 | -0.2 / +0.1 | -0.1 / -0.2 |
| Concordant flagged (n = 231, events 91) | 33.0 (27.3–39.1); 745 | 27.4–38.7; 0 | 33.1 (27.3–39.4); 9 | +0.2 / -0.4 | +0.0 / +0.3 |
| Flagged only under the reference rule (n = 52, events 11) | 21.1 (10.8–32.4); 745 | 11.7–32.8; 0 | 21.2 (11.3–32.1); 9 | +0.9 / +0.5 | +0.5 / -0.3 |
| Flagged only under the comparison rule (n = 5, events 2) | not reported (<40 patients or <10 events); 745 | —; 0 | not reported; 9 | — | — |

| Quantity | Registered: OR (95% CI); failures | Method A: 95% CI; failures | Method B: OR (95% CI); failures | A minus registered, lower / upper | B minus registered, lower / upper |
| --- | --- | --- | --- | --- | --- |
| OR, reference flag | 1.09 (0.74–1.59); 753 | 0.75–1.58; 0 | 1.09 (0.74–1.59); 0 | +0.01 / -0.01 | +0.00 / +0.00 |
| OR, comparison flag | 1.32 (0.89–1.92); 753 | 0.90–1.92; 0 | 1.32 (0.90–1.92); 0 | +0.01 / -0.01 | +0.02 / +0.00 |
| Ratio of ORs (comparison / | 1.21 (0.98–1.49); 753 | 0.99–1.49; 0 | 1.21 (0.98–1.51); 0 | +0.01 / -0.00 | +0.00 / +0.02 |

| Quantity | Registered: OR (95% CI); failures | Method A: 95% CI; failures | Method B: OR (95% CI); failures | A minus registered, lower / upper | B minus registered, lower / upper |
| --- | --- | --- | --- | --- | --- |
| reference) | | | | | |

*Glm warnings about non-integer successes under fractional weights (expected; not failures): 2,000 fits for the standardised risks and 4,000 fits for the flag ORs.*

**Method A: fits that did not pass logistic regression, or failed (reasons classified as in U29c).**

| Contrast | Reason for Firth | Result | Fits |
| --- | --- | --- | --- |
| Confirmation cohort (population C), primary contrast | logistic regression not passed (stability check failed)→ Firth | fitted | 32 |
| Confirmation cohort (population C), secondary contrast | logistic regression not passed (stability check failed)→ Firth | fitted | 108 |
| Discovery cohort (R0), primary contrast | logistic regression not passed (stability check failed)→ Firth | fitted | 102 |
| Discovery cohort (R0), primary contrast | logistic regression not passed (stability check failed)→ Firth | Firth did not meet the convergence criteria (lconv, gconv, xconv, maxit) | 1 |
| VitalDB, primary contrast | logistic regression not passed (stability check failed)→ Firth | fitted | 75 |

### A7. Run and retry records (summary)

- **Confirmation analyses (tag v3-real-r1):**
  - every task was run twice in independent processes, and all 63 result files were byte-identical;
  - 6 attempts that failed because of local software-environment errors were repeated (package loading 3, file information 1, locked binding 2);
  - the error lines are kept in the repository, and the comparison used only files from successful attempts (D-U29-2).
- **Masked drill before registration:** each of the nine jobs ran in its own process with up to 8 attempts; the two drill runs completed with identical hashes.
- **Clean-environment reproduction (24 October 2026):**

  - part 1, from tag v3-real-r1: attempt 1 of the VitalDB Module M job failed because a read-only data link was missing; attempt 1 of Module C1 ended with a locked-binding error; attempt 1 of the VitalDB Module L job ended without output (a process crash). Each was rerun as it stood, after the link had been added in the first case.
  - part 2, from tag ms-draft-v4-pre2: attempt 1 of Table 1 ended with a locked-binding error; attempt 1 of the figures failed because a summary report outside the repository was missing. Both were rerun, the second after the report had been copied into the clone.
- **Outcomes by sex (U25d):** run once in each of two independent processes, with byte-identical outputs; attempt 1 of run 2 was an environment error and was rerun as it stood.
- **Bootstrap sensitivity analysis (U29d):** run once in each of two independent processes, with byte-identical output files; attempt 1 of run 2 was an environment error while loading packages and was rerun as it stood.
- **Earlier plans:**
  - version 2.0 analyses were run twice in independent processes and accepted only if the full-precision results were identical;
  - the Module F aggregation was run in chunks, one process per scenario, in two independent passes, and accepted only when all 65 aggregated objects were identical.
- **Decomposition of the aggregation effect (U30):** run once in each of two independent processes, with byte-identical output; run 1 needed three attempts after environment errors and run 2 two; completed populations were carried over through saved partial results.
- **Exploratory scenario U31F:** run once in each of two independent processes per cohort, with all 54 output files byte-identical; several attempts ended with locked-binding errors and were rerun as they stood, completed variants being carried over.

- **Unadjusted estimates and length of stay (U32):** run once in each of two independent processes, with byte-identical outputs; attempt 1 of run 2 was an environment error while loading packages.
- **Compatibility with the 2020 public version (U33):** run once in each of two independent processes per cohort, with all 49 output files byte-identical; attempt 1 of the confirmation cohort in run 1 was an environment error.
- **One-command re-run package (dry run, 24 October 2026):** a clone from the git bundle reran the registered analyses and the post hoc analyses U29d, U30, U31F and U32; all 139 result files were byte-identical to the original runs. Two earlier attempts failed because of the package environment and a script encoding, and were corrected before the successful run.

#### A8. Post hoc analyses after draft v5 (U30, U31F, U32 and U33)

- U30, decomposition of the aggregation effect: reproduced verbatim in Supplement S11.3 (tags u30-plan-r1 and u30-r1).
- U32, unadjusted estimates and postoperative length of stay: reproduced verbatim in Supplement S10.6 and in Table 1 (tags u32-plan-r1 and u32-r1).
- U33, compatibility with the 2020 public version of BP-03: reproduced verbatim in Supplement S11.4 (tags u33-plan-r1 and u33-r1). Its section on the source of the VitalDB tracks is the deviation-log entry of 24 October 2026 (line 286), and its check of public material is A8.2.
- U34, minutes needed to change indeterminate classifications and intervals between readings: reproduced verbatim in Supplement S11.5 (tags u34-plan-r1 and u34-r1).
- U35, database-wide pass rates by implementation: reproduced verbatim in Supplement S11.6 (tags u35-plan-r1 and u35-r1).
- Full reports of U30, U32, U33, U34 and U35 (plan, implementation checks, comparison of the two runs, deviations and the items of the decision log that concern the results): A8.3–A8.7; tables reproduced verbatim in Supplementary Digital Content (S1–S12) are not repeated.

#### A8.1 Exploratory scenario U31F (post hoc; tags u31f-plan-r1 and u31f-r1)

[Note added later: five-minute-median values in this section were updated after the correction described in Supplement S2 (tag u42-d3fix-r1).]

*Exploratory scenario based on an unverified description of the BP-03 exclusions (a search-engine excerpt of a login-only document). It does not support any conclusion about the official specification; see Supplement S11.4 for the check against the 2020 public version.*

**Robustness check against an unverified description of the BP-03 exclusions (U31F, post hoc; exposure data only).**

**Table A. Cases meeting each exclusion, by cohort (all cases; arterial-line cases)**

| | Discovery cohort (MOVER) | Confirmation cohort (MOVER) | VitalDB |
|---|---|---|---|
| Cases | 730; 320 | 1,690; 534 | 1,363; 745 |
| F1: ASA physical status ≥5 | 0; 0 | 0; 0 | 0; 0 |
| F1: ASA missing (not excluded) | 0; 0 | 0; 0 | 13; 7 |
| F1: organ procurement (name rule) | 0; 0 | 0; 0 | 0; 0 |
| F1: excluded in total | 0; 0 | 0; 0 | 0; 0 |
| F2: baseline from level 1 (preoperative PRE-OP records) | 702; 307 | 1,605; 507 | 0; 0 |
| F2: baseline from level 2 (first MAP in room) | 28; 13 | 85; 27 | 1,363; 745 |
| F2: baseline from level 3 (first valid MAP in the specification window; approximation) | 0; 0 | 0; 0 | 0; 0 |
| F2: no baseline at any level (not excluded) | 0; 0 | 0; 0 | 0; 0 |
| F2: baseline <60, level 1 | 0; 0 | 0; 0 | 0; 0 |
| F2: baseline <60, level 2 | 1; 1 | 6; 4 | 59; 57 |
| F2: baseline <60, level 3 | 0; 0 | 0; 0 | 0; 0 |
| F2: excluded in total | 1; 1 | 6; 4 | 59; 57 |
| F3: excluded in total (F1 or F2) | 1; 1 | 6; 4 | 59; 57 |
| F3: meeting both | 0; 0 | 0; 0 | 0; 0 |
| Check: age <18 years | 0; 0 | 0; 0 | 0; 0 |
| Check: age not numeric | 0; 0 | 0; 0 | 1; 1 |
| Check: cardiac surgery (name rule) | 0; 0 | 0; 0 | 0; 0 |
| Check: department other than General surgery (VitalDB only) | 0; 0 | 0; 0 | 0; 0 |

**Table B (Discovery cohort (MOVER)). Module M items 1, 2 and 4: registered result and each exclusion variant (change from registered in brackets)**

| | Registered (v3-real-r1) | F1 | F2 | F3 |
|---|---|---|---|---|
| Cases analyzed: all; arterial line | 730; 320 | 730; 320 (none excluded; registered result) | 729; 319 | 729; 319 |
| Item 1, engine >15 vs specification >15, all cases: net difference in flagged proportion, percentage points (95% CI) | -0.8 (-1.9 to 0.3) | -0.8 (-1.9 to 0.3) [0.0] | -0.8 (-2.1 to 0.3) [0.0] | -0.8 (-2.1 to 0.3) [0.0] |
| kappa | 0.947 | 0.947 [0.000] | 0.947 [0.000] | 0.947 [0.000] |
| Item 1, same, arterial-line cases: net difference in flagged proportion, percentage points (95% CI) | -0.3 (-2.5 to 1.9) | -0.3 (-2.5 to 1.9) [0.0] | -0.3 (-2.5 to 1.9) [0.0] | -0.3 (-2.5 to 1.9) [0.0] |
| kappa | 0.917 | 0.917 [0.000] | 0.917 [0.000] | 0.917 [0.000] |
| Item 1, same, other cases: net difference in flagged proportion, percentage points (95% CI) | -1.2 (-2.4 to -0.2) | -1.2 (-2.4 to -0.2) [0.0] | -1.2 (-2.4 to -0.2) [0.0] | -1.2 (-2.4 to -0.2) [0.0] |
| kappa | 0.963 | 0.963 [0.000] | 0.963 [0.000] | 0.963 [0.000] |
| Item 1, ≥15 minutes (sensitivity), all cases: net difference in flagged proportion, percentage points (95% CI) | -1.0 (-2.1 to 0.1) | -1.0 (-2.1 to 0.1) [0.0] | -1.0 (-2.1 to 0.1) [0.0] | -1.0 (-2.1 to 0.1) [0.0] |
| kappa | 0.951 | 0.951 [0.000] | 0.951 [0.000] | 0.951 [0.000] |
| Item 1, sources carried forward separately, all cases: net difference in flagged proportion, percentage points (95% CI) | -2.9 (-4.4 to -1.4) | -2.9 (-4.4 to -1.4) [0.0] | -2.9 (-4.5 to -1.4) [0.0] | -2.9 (-4.5 to -1.4) [0.0] |
| kappa | 0.902 | 0.902 [0.000] | 0.901 [0.000] | 0.901 [0.000] |
| Item 1, excluding first valid MAP <65 (registered approximation), all cases: net difference in flagged proportion, percentage points (95% CI) | -0.6 (-1.7 to 0.4) | -0.6 (-1.7 to 0.4) [0.0] | -0.6 (-1.7 to 0.4) [0.0] | -0.6 (-1.7 to 0.4) [0.0] |
| kappa | 0.956 | 0.956 [0.000] | 0.956 [0.000] | 0.956 [0.000] |
| Item 2, full resolution vs five-minute medians (start 0), arterial line: net difference, percentage points (95% CI) | -10.3 (-13.8 to -6.9) | -10.3 (-13.8 to -6.9) [0.0] | -10.3 (-13.8 to -7.2) [0.0] | -10.3 (-13.8 to -7.2) [0.0] |
| kappa | 0.796 | 0.796 [0.000] | 0.795 [-0.001] | 0.795 [-0.001] |
| Item 2, full resolution vs five-minute medians (start 1), arterial line: net difference, percentage points (95% CI) | -10.6 (-14.1 to -7.5) | -10.6 (-14.1 to -7.5) [0.0] | -10.7 (-14.1 to -7.5) [0.0] | -10.7 (-14.1 to -7.5) [0.0] |
| kappa | 0.790 | 0.790 [0.000] | 0.789 [-0.001] | 0.789 [-0.001] |
| Item 2, full resolution vs five-minute medians (start 2), arterial line: net difference, percentage points (95% CI) | -10.3 (-13.8 to -7.2) | -10.3 (-13.8 to -7.2) [0.0] | -10.3 (-13.8 to -7.2) [0.0] | -10.3 (-13.8 to -7.2) [0.0] |
| kappa | 0.796 | 0.796 [0.000] | 0.795 [-0.001] | 0.795 [-0.001] |

| | Registered (v3-real-r1) | F1 | F2 | F3 |
| --- | --- | --- | --- | --- |
| Item 2, full resolution vs five-minute medians (start 3), arterial line: net difference, percentage points (95% CI) | -10.6 (-14.1 to -7.2) | -10.6 (-14.1 to -7.2) [0.0] | -10.7 (-14.4 to -7.2) [0.0] | -10.7 (-14.4 to -7.2) [0.0] |
| kappa | 0.790 | 0.790 [0.000] | 0.789 [-0.001] | 0.789 [-0.001] |
| Item 2, full resolution vs five-minute medians (start 4), arterial line: net difference, percentage points (95% CI) | -10.6 (-14.1 to -7.2) | -10.6 (-14.1 to -7.2) [0.0] | -10.7 (-14.1 to -7.5) [0.0] | -10.7 (-14.1 to -7.5) [0.0] |
| kappa | 0.790 | 0.790 [0.000] | 0.789 [-0.001] | 0.789 [-0.001] |
| Item 4, engine combination, >15, all cases: flagged regardless / indeterminate / not flagged regardless | 271 / 213 / 246 | 271 / 213 / 246 | 270 / 213 / 246 | 270 / 213 / 246 |
| indeterminate proportion, % | 29.2 | 29.2 [0.0] | 29.2 [0.0] | 29.2 [0.0] |
| Item 4, specification combination, >15, all cases: flagged regardless / indeterminate / not flagged regardless | 265 / 134 / 331 | 265 / 134 / 331 | 264 / 134 / 331 | 264 / 134 / 331 |
| indeterminate proportion, % | 18.4 | 18.4 [0.0] | 18.4 [0.0] | 18.4 [0.0] |
| Item 4, specification combination, ≥15, all cases: flagged regardless / indeterminate / not flagged regardless | 277 / 140 / 313 | 277 / 140 / 313 | 276 / 140 / 313 | 276 / 140 / 313 |
| indeterminate proportion, % | 19.2 | 19.2 [0.0] | 19.2 [0.0] | 19.2 [0.0] |
| Item 4, specification combination, >15, arterial line: flagged regardless / indeterminate / not flagged regardless | 181 / 26 / 113 | 181 / 26 / 113 | 180 / 26 / 113 | 180 / 26 / 113 |
| indeterminate proportion, % | 8.1 | 8.1 [0.0] | 8.2 [0.0] | 8.2 [0.0] |
| Item 4, specification combination with five-minute medians (start 0), >15, arterial line: flagged regardless / indeterminate / not flagged regardless | 148 / 52 / 120 | 148 / 52 / 120 | 147 / 52 / 120 | 147 / 52 / 120 |
| indeterminate proportion, % | 16.2 | 16.2 [0.0] | 16.3 [+0.1] | 16.3 [+0.1] |

#### Table B (Confirmation cohort (MOVER)). Module M items 1, 2 and 4: registered result and each exclusion variant (change from registered in brackets)

| | Registered (v3-real-r1) | F1 | F2 | F3 |
| --- | --- | --- | --- | --- |
| Cases analyzed: all; arterial line | 1,690; 534 | 1,690; 534 (none excluded; registered result) | 1,684; 530 | 1,684; 530 |
| Item 1, engine >15 vs specification >15, all cases: net difference in flagged proportion, percentage points (95% CI) | -1.7 (-2.4 to -0.9) | -1.7 (-2.4 to -0.9) [0.0] | -1.6 (-2.4 to -0.8) [+0.1] | -1.6 (-2.4 to -0.8) [+0.1] |
| kappa | 0.935 | 0.935 [0.000] | 0.936 [+0.001] | 0.936 [+0.001] |
| Item 1, same, arterial-line cases: net difference in flagged proportion, | -1.1 (-3.0 to 0.6) | -1.1 (-3.0 to 0.6) [0.0] | -1.1 (-3.0 to 0.8) [0.0] | -1.1 (-3.0 to 0.8) [0.0] |

| | Registered (v3-real-r1) | F1 | F2 | F3 |
| --- | --- | --- | --- | --- |
| percentage points (95% CI) | | | | |
| kappa | 0.910 | 0.910 [0.000] | 0.909 [-0.001] | 0.909 [-0.001] |
| Item 1, same, other cases: net difference in flagged proportion, percentage points (95% CI) | -1.9 (-2.7 to -1.1) | -1.9 (-2.7 to -1.1) [0.0] | -1.8 (-2.6 to -1.0) [+0.1] | -1.8 (-2.6 to -1.0) [+0.1] |
| kappa | 0.944 | 0.944 [0.000] | 0.946 [+0.002] | 0.946 [+0.002] |
| Item 1, ≥15 minutes (sensitivity), all cases: net difference in flagged proportion, percentage points (95% CI) | -1.5 (-2.2 to -0.8) | -1.5 (-2.2 to -0.8) [0.0] | -1.4 (-2.1 to -0.7) [+0.1] | -1.4 (-2.1 to -0.7) [+0.1] |
| kappa | 0.941 | 0.941 [0.000] | 0.942 [+0.001] | 0.942 [+0.001] |
| Item 1, sources carried forward separately, all cases: net difference in flagged proportion, percentage points (95% CI) | -4.3 (-5.4 to -3.3) | -4.3 (-5.4 to -3.3) [0.0] | -4.3 (-5.3 to -3.3) [0.0] | -4.3 (-5.3 to -3.3) [0.0] |
| kappa | 0.879 | 0.879 [0.000] | 0.880 [+0.001] | 0.880 [+0.001] |
| Item 1, excluding first valid MAP <65 (registered approximation), all cases: net difference in flagged proportion, percentage points (95% CI) | -1.3 (-2.1 to -0.6) | -1.3 (-2.1 to -0.6) [0.0] | -1.3 (-2.1 to -0.6) [0.0] | -1.3 (-2.1 to -0.6) [0.0] |
| kappa | 0.940 | 0.940 [0.000] | 0.940 [0.000] | 0.940 [0.000] |
| Item 2, full resolution vs five-minute medians (start 0), arterial line: net difference, percentage points (95% CI) | -11.6 (-14.6 to -9.0) | -11.6 (-14.6 to -9.0) [0.0] | -11.7 (-14.9 to -8.9) [-0.1] | -11.7 (-14.9 to -8.9) [-0.1] |
| kappa | 0.740 | 0.740 [0.000] | 0.737 [-0.002] | 0.737 [-0.002] |
| Item 2, full resolution vs five-minute medians (start 1), arterial line: net difference, percentage points (95% CI) | -10.9 (-13.7 to -7.9) | -10.9 (-13.7 to -7.9) [0.0] | -10.9 (-14.0 to -7.9) [-0.1] | -10.9 (-14.0 to -7.9) [-0.1] |
| kappa | 0.740 | 0.740 [0.000] | 0.738 [-0.002] | 0.738 [-0.002] |
| Item 2, full resolution vs five-minute medians (start 2), arterial line: net difference, percentage points (95% CI) | -12.2 (-15.2 to -9.4) | -12.2 (-15.2 to -9.4) [0.0] | -12.3 (-15.1 to -9.4) [-0.1] | -12.3 (-15.1 to -9.4) [-0.1] |
| kappa | 0.736 | 0.736 [0.000] | 0.733 [-0.002] | 0.733 [-0.002] |
| Item 2, full resolution vs five-minute medians (start 3), arterial line: net difference, percentage points (95% CI) | -12.0 (-14.8 to -9.2) | -12.0 (-14.8 to -9.2) [0.0] | -12.1 (-15.1 to -9.2) [-0.1] | -12.1 (-15.1 to -9.2) [-0.1] |
| kappa | 0.747 | 0.747 [0.000] | 0.745 [-0.002] | 0.745 [-0.002] |
| Item 2, full resolution vs five-minute medians (start 4), arterial line: net difference, percentage points (95% CI) | -12.4 (-15.4 to -9.6) | -12.4 (-15.4 to -9.6) [0.0] | -12.5 (-15.3 to -9.6) [-0.1] | -12.5 (-15.3 to -9.6) [-0.1] |
| kappa | 0.732 | 0.732 [0.000] | 0.729 [-0.003] | 0.729 [-0.003] |
| Item 4, engine combination, >15, all cases: | 516 / 502 / | 516 / 502 / 672 | 511 / 501 / | 511 / 501 / |

| | Registered (v3-real-r1) | F1 | F2 | F3 |
|---|---|---|---|---|
| flagged regardless / indeterminate / not flagged regardless | 672 | | 672 | 672 |
| indeterminate proportion, % | 29.7 | 29.7 [0.0] | 29.8 [0.0] | 29.8 [0.0] |
| Item 4, specification combination, >15, all cases: flagged regardless / indeterminate / not flagged regardless | 488 / 322 / 880 | 488 / 322 / 880 | 484 / 320 / 880 | 484 / 320 / 880 |
| indeterminate proportion, % | 19.1 | 19.1 [0.0] | 19.0 [-0.1] | 19.0 [-0.1] |
| Item 4, specification combination, ≥15, all cases: flagged regardless / indeterminate / not flagged regardless | 525 / 330 / 835 | 525 / 330 / 835 | 521 / 328 / 835 | 521 / 328 / 835 |
| indeterminate proportion, % | 19.5 | 19.5 [0.0] | 19.5 [0.0] | 19.5 [0.0] |
| Item 4, specification combination, >15, arterial line: flagged regardless / indeterminate / not flagged regardless | 248 / 41 / 245 | 248 / 41 / 245 | 245 / 40 / 245 | 245 / 40 / 245 |
| indeterminate proportion, % | 7.7 | 7.7 [0.0] | 7.5 [-0.1] | 7.5 [-0.1] |
| Item 4, specification combination with five-minute medians (start 0), >15, arterial line: flagged regardless / indeterminate / not flagged regardless | 186 / 103 / 245 | 186 / 103 / 245 | 183 / 102 / 245 | 183 / 102 / 245 |
| indeterminate proportion, % | 19.3 | 19.3 [0.0] | 19.2 [0.0] | 19.2 [0.0] |

#### Table B (VitalDB). Module M items 1, 2 and 4: registered result and each exclusion variant (change from registered in brackets)

| | Registered (v3-real-r1) | F1 | F2 | F3 |
|---|---|---|---|---|
| Cases analyzed: all; arterial line | 1,363; 745 | 1,363; 745 (none excluded; registered result) | 1,304; 688 | 1,304; 688 |
| Item 1, engine >15 vs specification >15, all cases: net difference in flagged proportion, percentage points (95% CI) | -1.1 (-1.9 to -0.3) | -1.1 (-1.9 to -0.3) [0.0] | -1.1 (-1.9 to -0.2) [0.0] | -1.1 (-1.9 to -0.2) [0.0] |
| kappa | 0.950 | 0.950 [0.000] | 0.949 [-0.001] | 0.949 [-0.001] |
| Item 1, same, arterial-line cases: net difference in flagged proportion, percentage points (95% CI) | -1.3 (-2.7 to 0.0) | -1.3 (-2.7 to 0.0) [0.0] | -1.3 (-2.8 to 0.1) [0.0] | -1.3 (-2.8 to 0.1) [0.0] |
| kappa | 0.927 | 0.927 [0.000] | 0.924 [-0.004] | 0.924 [-0.004] |
| Item 1, same, other cases: net difference in flagged proportion, percentage points (95% CI) | -0.8 (-1.6 to -0.2) | -0.8 (-1.6 to -0.2) [0.0] | -0.8 (-1.6 to -0.2) [0.0] | -0.8 (-1.6 to -0.2) [0.0] |
| kappa | 0.981 | 0.981 [0.000] | 0.981 [0.000] | 0.981 [0.000] |
| Item 1, ≥15 minutes (sensitivity), all cases: net difference in flagged proportion, percentage points (95% CI) | -0.1 (-0.8 to 0.5) | -0.1 (-0.8 to 0.5) [0.0] | -0.1 (-0.8 to 0.6) [+0.1] | -0.1 (-0.8 to 0.6) [+0.1] |
| kappa | 0.962 | 0.962 [0.000] | 0.962 | 0.962 |

| | Registered (v3-real-r1) | F1 | F2 | F3 |
|---|---|---|---|---|
| | | | [0.000] | [0.000] |
| Item 1, sources carried forward separately, all cases: net difference in flagged proportion, percentage points (95% CI) | -2.9 (-4.0 to -1.9) | -2.9 (-4.0 to -1.9) [0.0] | -2.9 (-4.0 to -1.8) [-0.1] | -2.9 (-4.0 to -1.8) [-0.1] |
| kappa | 0.917 | 0.917 [0.000] | 0.914 [-0.003] | 0.914 [-0.003] |
| Item 1, excluding first valid MAP <65 (registered approximation), all cases: net difference in flagged proportion, percentage points (95% CI) | -1.1 (-1.9 to -0.2) | -1.1 (-1.9 to -0.2) [0.0] | -1.1 (-1.9 to -0.2) [0.0] | -1.1 (-1.9 to -0.2) [0.0] |
| kappa | 0.949 | 0.949 [0.000] | 0.949 [0.000] | 0.949 [0.000] |
| Item 2, full resolution vs five-minute medians (start 0), arterial line: net difference, percentage points (95% CI) | -6.3 (-8.2 to -4.4) | -6.3 (-8.2 to -4.4) [0.0] | -6.1 (-8.1 to -4.2) [+0.2] | -6.1 (-8.1 to -4.2) [+0.2] |
| kappa | 0.835 | 0.835 [0.000] | 0.835 [0.000] | 0.835 [0.000] |
| Item 2, full resolution vs five-minute medians (start 1), arterial line: net difference, percentage points (95% CI) | -6.6 (-8.6 to -4.8) | -6.6 (-8.6 to -4.8) [0.0] | -6.4 (-8.3 to -4.5) [+0.2] | -6.4 (-8.3 to -4.5) [+0.2] |
| kappa | 0.835 | 0.835 [0.000] | 0.835 [0.000] | 0.835 [0.000] |
| Item 2, full resolution vs five-minute medians (start 2), arterial line: net difference, percentage points (95% CI) | -6.7 (-8.9 to -4.8) | -6.7 (-8.9 to -4.8) [0.0] | -6.2 (-8.3 to -4.2) [+0.5] | -6.2 (-8.3 to -4.2) [+0.5] |
| kappa | 0.826 | 0.826 [0.000] | 0.832 [+0.006] | 0.832 [+0.006] |
| Item 2, full resolution vs five-minute medians (start 3), arterial line: net difference, percentage points (95% CI) | -5.9 (-7.8 to -4.0) | -5.9 (-7.8 to -4.0) [0.0] | -5.4 (-7.4 to -3.5) [+0.5] | -5.4 (-7.4 to -3.5) [+0.5] |
| kappa | 0.844 | 0.844 [0.000] | 0.852 [+0.008] | 0.852 [+0.008] |
| Item 2, full resolution vs five-minute medians (start 4), arterial line: net difference, percentage points (95% CI) | -5.5 (-7.4 to -3.6) | -5.5 (-7.4 to -3.6) [0.0] | -5.2 (-7.3 to -3.3) [+0.3] | -5.2 (-7.3 to -3.3) [+0.3] |
| kappa | 0.853 | 0.853 [0.000] | 0.855 [+0.002] | 0.855 [+0.002] |
| Item 4, engine combination, >15, all cases: flagged regardless / indeterminate / not flagged regardless | 490 / 679 / 194 | 490 / 679 / 194 | 459 / 651 / 194 | 459 / 651 / 194 |
| indeterminate proportion, % | 49.8 | 49.8 [0.0] | 49.9 [+0.1] | 49.9 [+0.1] |
| Item 4, specification combination, >15, all cases: flagged regardless / indeterminate / not flagged regardless | 475 / 302 / 586 | 475 / 302 / 586 | 445 / 295 / 564 | 445 / 295 / 564 |
| indeterminate proportion, % | 22.2 | 22.2 [0.0] | 22.6 [+0.5] | 22.6 [+0.5] |
| Item 4, specification combination, ≥15, all cases: flagged regardless / indeterminate / not flagged regardless | 509 / 270 / 584 | 509 / 270 / 584 | 479 / 263 / 562 | 479 / 263 / 562 |
| indeterminate proportion, % | 19.8 | 19.8 [0.0] | 20.2 [+0.4] | 20.2 [+0.4] |
| Item 4, specification combination, >15, | 293 / 130 / | 293 / 130 / 322 | 264 / 124 / | 264 / 124 / |

| | Registered (v3-real-r1) | F1 | F2 | F3 |
|---|---|---|---|---|
| arterial line: flagged regardless / indeterminate / not flagged regardless | 322 | | 300 | 300 |
| indeterminate proportion, % | 17.4 | 17.4 [0.0] | 18.0 [+0.6] | 18.0 [+0.6] |
| Item 4, specification combination with five-minute medians (start 0), >15, arterial line: flagged regardless / indeterminate / not flagged regardless | 246 / 228 / 271 | 246 / 228 / 271 | 222 / 210 / 256 | 222 / 210 / 256 |
| indeterminate proportion, % | 30.6 | 30.6 [0.0] | 30.5 [-0.1] | 30.5 [-0.1] |

*Post hoc robustness check (plan protocol/U31F_plan.md, tag u31f-plan-r1); exposure data only. The exclusion thresholds come from a secondary description of the MPOG BP-03 logic that could not be verified from public sources (the public specification page lists no exclusions and the flowchart requires sign-in); they are not the official MPOG definition.*

*F1 excludes ASA physical status 5–6 and organ procurement identified from procedure names (neither database has a CPT field). F2 excludes a baseline MAP <60 mmHg, taking the baseline from the highest available level: (1) preoperative PRE-OP flowsheet records within 24 hours before entering the room (median; MOVER only; VitalDB has no preoperative blood-pressure field), (2) the first MAP in the room (VitalDB: from the start of recording, as it has no in-room time), (3) the first valid MAP in the specification window (approximation). F3 applies both. Cases without ASA or without a baseline at any level were kept.*

*Age <18 years, cardiac surgery and labour epidurals are excluded by the cohort definitions; the counts in Table A confirm this where a field exists. Each variant recomputes module M with the frozen function on the remaining cases; per-case results were identical to the registered ones. Differences are variant minus registered and are descriptive; no tests are made.*

#### A8.2 Check of public material for VitalDB case-level information (U33, section 4)

The scan report is `output_safe/U33_vitaldb_caseid_scan.md` (script `R/U33_vdb_scan.R`), with counts for each file in `output_safe/U33_vitaldb_caseid_scan_files.csv`. This file records the review of the hits. Only the "shape" of the hit lines was viewed, with every digit replaced by 9; no caseid or value was output.

##### *1. Results of the scan*

| Material | Files scanned | Meeting the instruction's rule | A: caseid as a table header | B: lines like a caseid list | C: other hits |
|---|---|---|---|---|---|
| OSF frozen code package (local copy, SHA-256 `c2e036a6…`, identical to the registration attachment) | 39 | 37 | 0 | 1 | 36 |
| Draft public code package (zip contents counted) | 442 | 405 | 0 | 17 | 388 |
| Supplementary Material v5 and online archive v5 (md, docx and for_review copies) | 6 | 6 | 0 | 6 | 0 |

The instruction's rule is "3 or more caseids on one line" or "a caseid column name". caseids are small integers from 1–6388, so the rule hits almost every file that contains numbers, as expected.

##### *2. Review*

- **Class A (tables with caseid as a header):** 0 in all three groups. No csv, tsv, txt or md table has a caseid column.
- **Class B:** 24 files have lines with "at least 10 fragments, more than 80% of them caseids". The shapes of these lines were viewed one by one; all are of the following kinds, and none is a caseid list:
  - rows of summary tables, for example `| Age, yr | 9 (9 9) | …` and `| H9 Minutes < 9 | 9.9 (9.9 9.9) | …`, from Table 1, the module tables of the Supplementary Material, the tables of protocol v1.1 and `C0b_exposure_r3.md`;
  - numeric constants or strings in code, for example `99_verify.R`, `R/U25a_merge.R`, `R/U25b_supplement.R`, `R/U25e_checklists.R`, `U3b_vitaldb_cohort_r2.R` and `U18_moduleF_driver.ps1`;
  - Chinese comments in unit tests that describe synthetic blood-pressure series, for example `tests/test_U28_m.R` (also in the OSF frozen code package) and `tests/test_exposure_engine.R`. On reading, the Chinese characters became spaces, leaving only minute counts and MAP values

such as 60 and 80; the file header states that the series are constructed by hand.

  - enumerating sentences in protocols and implementation notes, for example `protocol/U24_implementation_notes.md` and `protocol_frozen_v1.md`.

- **Class C:** mentions of caseid as a column name in code and notes, or small integers in numeric tables; not case-level information.

*3. Conclusion and action*

- **No VitalDB case-level information was found**: neither a caseid list nor a table listing caseids next to values or categories.
- **Draft public code package:** no file needs to be removed.
- **Frozen code package already uploaded to OSF:** nothing requires action by the authors.

*4. Limitations*

- Only caseids that appear as alphanumeric fragments can be found. Text in images and renumbered sequence numbers cannot be found.
- Class B was judged by viewing the shapes; the rules are given in the scan report.
- The Supplementary Material and the online archive contain **aggregate** VitalDB numbers, such as group sizes and distributions. These are not case-level information and are outside the scope of this check.

#### A8.3 Decomposition of the aggregation effect (U30; tags u30-plan-r1 and u30-r1)

[Note added later: five-minute-median values in this section were updated after the correction described in Supplement S2 (tag u42-d3fix-r1).]

**Plan (committed before the analysis code was written and run; protocol/U30_plan.md).** - Population: the arterial-line cases of the three cohorts, as in item 2 of module M (discovery cohort 320, confirmation cohort 534, VitalDB 745). - Comparison: the specification combination at full resolution (f_spec_5_full) against the same combination with five-minute median aggregation (f_spec_5_0). Window start 0 is the main analysis; starts 1–4 and the pair with a 15-minute carry-forward limit are reported as ranges. Boundary >15 minutes, with ≥15 minutes as a sensitivity analysis. - A: case-level 3 × 3 transition table of the three states (flagged regardless, indeterminate, not flagged regardless). - B: minute-level ledger (below 65, covered but not below 65, uncovered) and, for minutes below 65 at full resolution that are no longer below 65 after aggregation, the cause: b1 a valid median of 65 or more was used; b2a a higher cuff value of 65 or more was used in a valid window; b2b an invalid window was filled by a cuff value of 65 or more; b3 an invalid window with no cuff value (uncovered); b4 other. The validity rule in total is b2b + b3. The reverse direction and the position of the minutes within arterial monitoring are also reported. - C: case-level attribution for cases flagged regardless at full resolution but not after aggregation (restoring one cause at a time; the cause with the largest loss). - D: two rule variants, reported as classifications only (D-a: a window is valid with any reading; D-b: five-minute point sampling, as D2 of plan v1.1). - E: synthetic examples computed by hand and reproduced with the frozen functions (unit tests; no patient data). - Only the frozen module M functions were called; no tests, no P values; the results describe how much hypotension the algorithm records, not whether it is physiologically real.

**Implementation checks (all passed; results were written only after they passed).** - Per case, H, U and the state under both treatments were identical to the registered module M results. - The margins of table A equalled item 4 of module M (confirmation cohort: full resolution 248/41/245, aggregation 186/103/245). - Per patient, the minutes below 65 and the uncovered minutes of the ledger equalled H and U of module M.

**Two runs.** Two independent runs; the result table (503 rows) was byte-identical. Run 1 needed three attempts and run 2 two because of local software-environment errors (locked bindings while loading packages or in window_medians). Before the retry only the loading and output were changed: two constants were taken from the frozen file instead of loading the packages of module C1, and each population's summary was first written as a partial file so that completed populations were not recomputed.

**Results.** Reproduced verbatim in Supplement S11.3 (tables, synthetic examples and notes).

**Deviation log.** Entry of 24 October 2026 (A2; post hoc, exposure data only, reason: external review).

**Items of the decision log related to the results.** - b2a was 0 minutes in all three cohorts. This follows from the rules and is not an omission: at full resolution a cuff value recorded in the same minute already takes part in the higher-value rule, so a minute below 65 at full resolution has either a cuff value below 65 or none; and carried cuff values do not enter time covered by a valid median. In a valid window the rule therefore never takes a higher cuff value of 65 or more. The minutes lost on aggregation came mainly from b1 (82%–89%) and otherwise from the validity rule (b2b + b3, 11%–18%). - No other item.

#### A8.4 Unadjusted estimates and postoperative length of stay (U32; tags u32-plan-r1 and u32-r1)

**Plan (committed before running; protocol/U32_plan.md).** Two post hoc, descriptive additions after a STROBE self-check (item 16(a), unadjusted estimates; item 14(c), follow-up time), without Holm correction and without confirmatory interpretation. - 4a, unadjusted estimates in the confirmation cohort: the outcomes, analysis populations and exposure (per 10 engine minutes) of the registered module C1, with no covariates: CH1, CH3a and O4 by logistic regression (Firth regression when fitting failed, as in the frozen fitting function); CH2 by the likelihood-ratio test of the ≥15-minute indicator with and without minutes; CH3b by Firth regression only, as in the registered analysis. Only frozen functions were called. - 4b, postoperative length of stay in the three cohorts: days from the start point of O1 (MOVER: leaving the operating room; VitalDB: end of surgery) to discharge; median (interquartile range, type 7 quantiles) among patients discharged alive with a calculable stay; in-hospital deaths and survivors without a calculable stay counted separately; presented as new rows of Table 1 with a footnote.

**Implementation check (passed).** For every outcome, the number of cases and of events equalled the registered C1 results (v3-real-r1).

**Two runs.** Outcomes were read in real mode, with the gate value set only in the environment of the running process and never written to a file. Two independent runs; both output files were byte-identical. Attempt 1 of run 2 was an environment error while loading packages and was rerun unchanged.

**Results.** Reproduced verbatim in Supplement S10.6 (unadjusted estimates) and in Table 1 (length of stay and in-hospital deaths).

**Deviation log.** Entry of 24 October 2026 (A2; post hoc, reason: STROBE self-check).

**Items of the decision log related to the results.** The two additions were first written as separate files and merged into the manuscript and Supplementary Digital Content (S1–S12) of draft v6. The local R installation showed frequent random environment errors; the reliability of the results rests on two independent byte-identical runs of every analysis and on the implementation checks.

#### A8.5 Compatibility with the 2020 public version of BP-03 (U33; tags u33-plan-r1 and u33-r1)

**Plan (committed before the analysis code was written and run; protocol/U33_plan.md).** - Source: the most recent public BP-03 specification that needs no sign-in (Standardized Data File, Appendix 2, Version 2020, updated 5 October 2021; BP-03 last updated 20 September 2021), downloaded with the author's consent; the baseline exclusion and the artifact passages were checked word for word against the downloaded text, and the exclusions, artifact rules and other computation rules were listed item by item against the approximation of protocol version 3.0. - Population: all cases of the three cohorts and their arterial-line cases (discovery cohort 730 and 320; confirmation cohort 1,690 and 534; VitalDB 1,363 and 745); exposure data only. - G1: cases whose highest preoperative MAP (PRE-OP records within 24 hours before entering the room, 20–200 mmHg) is below 65 mmHg are excluded; cases without preoperative records are kept; not applicable to VitalDB. - G2: the specification side uses the public artifact rule (a reading is removed when its systolic and diastolic values differ by less than 5 mmHg; MAP below 10 removed; no upper limit; in VitalDB only the MAP rule applies), while the engine side keeps the registered readings. - G3: G1 and G2 combined.

- Items 1, 2 and 4 of module M were recomputed with the frozen functions; only the environment in which the reading functions look up their constants was replaced.

**Implementation checks (all passed).** - A synthetic self-check of the artifact rule passed. - G1: the remaining cases were identical, case by case and column by column, to the registered module M results. - G2 and G3: the engine combination reproduced the frozen engine minutes; the engine columns were identical case by case, and all columns were identical for cases whose readings did not change.

**Two runs.** Two independent runs; all 49 output files were byte-identical. One attempt (run 1, confirmation cohort) ended with an environment error and was rerun unchanged.

**Results.** Reproduced verbatim in Supplement S11.4. The section on the source of the VitalDB tracks is the deviation-log entry of 24 October 2026 (addendum on the source of the VitalDB blood-pressure tracks), and the check of public material for VitalDB case-level information is A8.2.

**Deviation log.** Two entries of 24 October 2026 (A2): the addendum on the source of the VitalDB tracks, and U33 (post hoc, exposure data only, reason: external review).

**Items of the decision log related to the results.** - The downloaded MPOG PDF is not placed in the public code package; the package keeps the source record (address and SHA-256) and the item-by-item list of rules (decided for draft v6). - G2 had a larger effect than G1 and than the exploratory scenario U31F, concentrated in MOVER arterial-line cases: the net difference between specification and engine changed by at most −4.3 percentage points (discovery-cohort arterial-line cases, the analysis excluding cases whose first valid MAP is below 65), kappa fell from about 0.92 to about 0.84–0.87, and the specification flagged fewer cases. Clues, from counts only and without a causal test: the public rule removed 3,149 readings in the discovery cohort and 5,466 in the confirmation cohort because systolic and diastolic values differed by less than 5 mmHg, mostly in arterial-line cases (2,561 and 4,518), and it kept values above 200 (1,172 and 1,793 reading rows). In VitalDB the changes were smaller (net difference +0.5 percentage points, kappa −0.005). G1 excluded only 1 case of the confirmation cohort.

#### A8.6 Minutes needed to change indeterminate classifications; monitoring gaps and BP-02 (U34; tags u34-plan-r1 and u34-r1)

**Plan (committed before the analysis code was written and run; protocol/U34_plan.md, which also contains the supplementary part on monitoring gaps and BP-02).** - Part A uses directly the registered per-case H, U and status of module M (v3-real-r1), without recomputing exposure, in three rule sets with the >15-minute boundary: the specification combination at full resolution (main; all cases and by monitoring method), the engine combination, and the specification combination with five-minute medians (start 0; arterial-line cases). For indeterminate cases ($H \leq 15 < H + U$) it describes $D = 15 − H$, the minutes of hypotension in the uncovered time that would change the classification, together with U and D/U. D is a quantity under the rules, not the probability that hypotension occurred in the gaps. - Source of the uncovered time: under the specification combination at full resolution, all of it is time beyond the 5-minute carry-forward limit with no reading (by construction); for arterial-line cases under the engine combination, the time that discarded cuff readings could have covered is not distinguishable from the existing files and no new engine logic was written; for aggregation, b3 of U30 is cited without recomputation. - Part B uses the readings and window of the specification combination, obtained with the frozen functions, and describes per case the longest interval between consecutive valid readings (both sources combined), whether any interval exceeded 10 minutes (the BP-02 gap of the 2020 public version, document pages 9–10; window approximated by the specification window because neither database has data-capture times; BP-02 exclusions not applied) and the number of intervals longer than 5 minutes; and, for cuff-monitored cases, the intervals between consecutive cuff readings. The time after the last reading is not a BP-02 gap but counts towards U.

**Implementation checks (all passed).** - In every row of part A the number of indeterminate cases (and of flagged and not flagged cases) equalled item 4 of module M. - The uncovered minutes recomputed from the readings of part B equalled the registered values case by case (discovery 730 of 730; confirmation 1,690 of 1,690; VitalDB 1,363 of 1,363). - A synthetic check confirmed that the interval algorithm gives the same uncovered minutes as the frozen function, with and without assignment of readings to whole minutes.

**Two runs.** Two independent runs, one process per cohort, each completed at the first attempt; all output files were byte-identical.

**Results.** Reproduced verbatim in Supplement S11.5.

**Deviation log.** Entry of 25 October 2026 (A2; post hoc, exposure data only, reason: external review).

**Items of the decision log related to the results.** - The source of the uncovered time for engine-combination arterial-line cases is given as not distinguishable. A related but not equivalent quantity exists in the registered results (the difference in U between the arterial-only and the higher-value combinations with a 15-minute carry-forward, item 3 of module M), but it refers to the specification window, not to the engine window, and was not reported. - In VitalDB, 149 of the 302 indeterminate cases (49.3%) had no interval longer than 5 minutes between consecutive readings; all their uncovered time followed the last reading. The time after the last reading had a median of about 10–12 minutes in VitalDB in every state, against about 4–7 minutes in MOVER, so in VitalDB many indeterminate classifications depend on the definition of the window end rather than on intraoperative gaps. - Among indeterminate cases, the longest interval between readings was more than 5 and at most 10 minutes, below the >10-minute interval criterion used to approximate BP-02, in 71 of 134 (53.0%) in the discovery cohort, 165 of 322 (51.2%) in the confirmation cohort and 107 of 302 (35.4%) in VitalDB. BP-02 was not reconstructed in full; only its gap criterion was applied. - In the internal version with counts of 1–10 shown as <11, masked counts are shown without a percentage.

#### A8.7 Database-wide pass rates by implementation (U35; tags u35-plan-r1 and u35-r1)

"Database-wide" in the original title refers to the case pools defined in Supplement S11.6.

**Plan (committed before the analysis code was written and run; protocol/U35_plan.md).** - Threshold: the BP-03 section of the 2020 public version gives

"Threshold" and "90%" (document page 14) without a direction; a pass rate of 90% or more is read as reaching it, and crossing is described, not tested. - Population: the eligibility definition of the earlier full-database extraction (U9b), per operation: MOVER, adult Epic cases with a valid window and adequate blood-pressure data (52,461 operations); VitalDB, adult cases with an arterial-pressure track and adequate data (3,653 cases), because local readings exist only for cases with an arterial track and nothing new was downloaded. - Denominator: the inclusion and exclusion items of the 2020 public version handled one by one as done, approximated or not possible (neither database has CPT codes): anesthesia type (general, neuraxial, monitored anesthesia care or regional), ASA 5–6, highest preoperative MAP below 65 mmHg (MOVER only, as G1 of U33), labour analgesia, organ procurement, cardiac surgery and heart, liver or lung transplant (name rules), and an undefined specification window. - Six implementations, each a parameter setting of the frozen module M functions: (1) specification combination, the registered approximation; (2) engine combination; (3) specification combination with sources carried forward separately and then the higher value (the frozen order-sensitivity option); (4) specification combination with the 2020 public artifact rules (G2 of U33); (5) specification combination with five-minute medians of the arterial series (start 0; arterial-line cases only); (6) specification combination with a 15-minute carry-forward limit. Boundary >15 minutes. - Reported for each database and implementation: the pass rate with a Wilson 95% CI; the three states; the lower bound counting indeterminate cases as flagged; the paired difference from implementation 1 (Newcombe method 10, without bootstrap); the cases whose pass status differs from implementation 1 (both directions, and per 1,000); whether 90% was reached; and the difference between the databases. Stratification by surgical service unit in MOVER was planned only if a department or service field existed.

**Implementation checks (all passed).** - Every step of the eligible populations equalled the U9b flow (MOVER 5 steps, VitalDB 7 steps, operations or cases and patients). - The engine combination reproduced the frozen engine (bp_metrics with a 15-minute carry-forward) case by case, minutes below 65 mmHg and arterial source, in all eligible cases (52,461 and 3,653). - Study-cohort cases within the eligible populations were identical, case by case, to the registered module M results for implementations 1, 2, 3, 5 and 6 (discovery cohort 730 of 730; confirmation cohort 1,690 of 1,690; VitalDB main cohort 779 of 1,363, including all 745 arterial-line cases). - For implementation 4, the three-state counts equalled G2 of U33 in the discovery and confirmation cohorts; in VitalDB they could not be compared, because only 779 of the 1,363 cohort cases are in the eligible population and U33 has no per-case results.

**Two runs.** Two independent runs (MOVER in 256 blocks, VitalDB in 10 blocks, with completion markers); all 804 output files were byte-identical. One attempt in run 1 ended with an environment error (locked binding) and was rerun unchanged.

**Results.** Reproduced verbatim in Supplement S11.6.

**Deviation log.** Entry of 25 October 2026 (A2; post hoc, exposure data only, reason: an external review recommended greater practical relevance).

**Items of the decision log related to the results.** - Stratification by surgical service unit was not done: MOVER has no department or service field. Procedure-name keyword groups and patient class are not service units and were not used as substitutes. - The VitalDB population is restricted to cases with an arterial-pressure track; a full VitalDB population would need the cuff tracks of about 2,664 further cases to be downloaded, which requires the authors' consent. - Anesthesia types not counted in MOVER: moderate sedation by non-anesthesia staff, local, topical, none, "choice per patient on day of surgery" and missing; the VitalDB type "Sedationalgesia" was counted as monitored anesthesia care. - Patients with two or more operations: 9,113 of 35,577 patients (25.6%) in the MOVER eligible population and 8,545 of 34,441 (24.8%) after the exclusions; the CIs ignore the correlation within patients. - [Note added later: patient-level cluster bootstrap intervals are given in Supplement S11.6.] - Main results: under implementation 1 the pass rate was 74.7% in MOVER (49,956 operations) and 67.6% in VitalDB (3,544 cases); the other implementations differed from it by −0.98 to +1.79 percentage points in MOVER and by −1.81 to +5.84 in VitalDB; no implementation reached 90%; the difference between the databases ranged from +3.07 to +8.75 percentage points across implementations.

### A9. Local data handling and identifier checks (U31)

All statistical analyses were executed locally in R on the first author's computer under project safeguards prohibiting display of row-level records: scripts wrote only aggregate summaries to the output directory, and outcome-reading scripts were gated until protocol registration. Automated whole-word scans across project logs, output summaries, and manuscript files for all 104,039 MOVER patient and case identifiers of at least six characters returned zero matches. VitalDB clinical tables (PhysioNet version 1.0.0, CC BY 4.0) and blood-pressure tracks (api.vitaldb.net) were used under their published terms.

### A10. License texts as read on 24 October 2026

*Text of the data agreement on the MOVER download page and of the Data Use Agreement on the VitalDB dataset page, as accessed on 24 October 2026 and archived in the repository (protocol/external/licence_texts_20261024.txt; MD5 07cf78a54cab2145cba454bebdaa6872). Reproduced verbatim, except that the name and e-mail address of a staff contact and the page's navigation and form text are omitted ([...]).*

> MOVER download.html (accessed 2026-10-24):
>
> […] UCI-OR Data UCI Agreement By signing and submitting this form, you agree to the terms and conditions below for requesting access to the restricted data. The contents of the dataset are derived from human clinical data that contained protected health information (PHI). The data was de-identified by the research team that established the dataset, and an approved third-party group validated de-identification. If I am granted access to the dataset: 1. I attest that all the information I provided in my application is true and correct. 2. I will not attempt to identify any individual from the dataset. 3. I will not redistribute the data. 4. If I find information within the data that I believe has the potential to identify an individual or institution, I will immediately contact the dataset administrators. 5. I understand that I was granted access to the UCI-OR restricted data for the sole purpose of ethical scientific research, and any other

use will lead to immediate termination of access. 6. If I openly disseminate my results, I will also contribute the code used to produce those results to a repository open to the research community. 7. Either party may terminate this agreement at any time but applicable obligations as outlined in this agreement will still apply. 8. For enquires, please contact [name and e-mail address omitted]. […]

VitalDB dataset page DUA:

Data Use Agreement 1. Objective This Agreement (hereinafter referred to as the "Agreement") is made in accordance with Article 18 (2) 4 of the Personal Information Protection Act and Article 16 (3) of the Bioethics Act of Korea, and the Health Insurance Portability and Accountability Act of 1996 (HIPPA) Regulation 45 CFR Part 160 and Part 164. This agreement is intended to specify the details necessary to allow the access of data users (hereinafter referred to as the "User") to the limited data set (hereinafter referred to as the "Data") provided by the VitalDB team (hereinafter referred to as the "Provider"). 2. Terms Unless otherwise specified, the definition of terms used in this Agreement shall be governed by the Personal Information Protection Law of the Republic of Korea and the United States HIPPA regulations. 3. License Users are permitted to use dataset from the Provider website subject to our terms of use. The dataset will be released to Users under a Creative Commons Attribution-NonCommercial-ShareAlike 4.0 International (CC BY-NC-SA 4.0) license. This license type has been applied to the VitalDB Open Dataset in order to maximize the dissemination and use of the Data. 4. Provider's obligation The provider prepares and presents the Data to the User. The following unique personal identifier and Protected Health Information (PHI) are removed from the Data provided: Name (including Chinese characters and full name), address, unique identifiers (resident registration number, passport number, foreigner registration number, driver's license number, medical record number, health insurance number, social welfare number, soldier’s serial number, business registration number), time (date of birth, anniversary, date of death, date of certification, date of hospital admission, date of discharge, date of operation, etc.), telephone number (mobile phone number, home phone number, work phone number, fax number), e-mail address, homepage address, account number, card number, various certificates and license numbers, biometric information (fingerprint, voice, iris, etc.), 5. User's obligation 1) The User can use the Data for research and development purposes. 2) The User must not disclose the Data to anyone who is not hired to the User without the consent of provider. If the User wishes to disclose the Data to his or her employee, the User must document the contract applying the same restrictions and conditions as those applied to him/herself to the employee, and have all legal responsibility for the use of the Data. 3) The User must not use or disclose the Data beyond the scope of this Agreement except as required by law. 4) The User must take appropriate security measures to prevent the use or disclosure of Data that is outside the scope of this Agreement. 5) The User must report to the Provider within 24 hours if you use or disclose the Data beyond the scope of this Agreement. 6) The User must not attempt to identify any personal information from the Data. 6. Change of contract 1) The Provider may change this Agreement if there are reasonable grounds, and in this case, the Provider shall post the date and reason for the change to the VitalDB website no later than 14 days prior to the change being applied. 2) Any change of the contract in accordance with paragraph 1 above shall become effective upon the User’s consent. However, if the User does not express the intention of rejection within a certain period of time, the User shall be deemed to have agreed to the revised contract. 3) The User is obliged to periodically check the notice on the VitalDB homepage. 4) The User is responsible for any damage caused by failure to confirm the changes to the Agreement. 7. Termination of contract 1) Unless otherwise specified, the term of this Agreement shall be five years. However, if there is no notice, the contract period is automatically extended. 2) The User may terminate the contract at any time by deleting the provided Data and notifying the Provider of this fact. 3) The Provider may terminate the Agreement at any time by giving notice to the User 30 days prior to termination. 4) The contract is immediately terminated if: a) The User is found to be in violation of HIPAA, the Personal Information Protection Act, or Bioethics Act. b) The User violates the laws or regulations of the country or organization to which he/she belongs. c) The User is presumed to have violated this Agreement in the sole judgment of the Provider. d) The benefit of the Provider is infringed by the sole judgment of the Provider. 8. Others 1) If the Data becomes no longer available due to related legislative changes, the Provider may limit the use of the Data after 14 days’ notice to the User. 2) Unless otherwise provided in this Agreement, the User’s right is not transferable to any third party. Acknowledgement Our project is currently supported by the Korea Medical Device Development Fund grant funded by the Korea government (the Ministry of Science and ICT, the Ministry of Trade, Industry and Energy, the Ministry of Health & Welfare, Republic of Korea, the Ministry of Food and Drug Safety) (Project Number: KMDF_PR_20200901_0144, 9991006817

#### A11. Author verification of implementation and procedural details

Operational conventions, coding details not specified verbatim in the protocol text, and software or layout procedures logged during development were verified by the authors against the registered protocols, frozen code, and analytic outputs. All registered analytic definitions and results were confirmed without re-analysis, with documentation clarifications noted in Supplement S7.

#### A12. Material moved from Supplementary Digital Content (S1–S12)

The subsections below were moved verbatim from Supplementary Digital Content (S1–S12) of draft v8 in draft v8b (27 October 2026), in the order of their original section numbers. Section, table and figure numbers are those of Supplementary Digital Content (S1–S12); Supplementary Digital Content (S1–S12) keeps each heading with a short summary.

### A12.1 S2.2 Key tags and commits of the git repository

*Moved from Supplementary Digital Content (S1–S12), section S2.2 (draft v8).*

*The list ends at draft v8c (27 October 2026), when it was last updated here; Supplement S2.2 lists the tags up to the submitted version.*

Tags mark the events of Fig. 1, the registered runs and the later checks; commit and date are read from the repository and listed in time order.

| Tag | Commit | Date | Meaning |
| --- | --- | --- | --- |
| `v2-post-review-r1` | bf49b04 | 2026-10-10 | Discovery analysis, final reviewed state (protocol committed locally before the exposure–outcome association was examined) |
| `u-prereal-freeze-r2` | 5fcf9e0 | 2026-10-11 | Version 1.1 code freeze (after registration, error handling only) |
| `u-real-r1` | 3c5f9fc | 2026-10-11 | Version 1.1 real-outcome runs |
| `u2-prereal-freeze-r2` | 18e2013 | 2026-10-14 | Version 2.0 code freeze |
| `u2-postreg-fix-r1` | 49afa90 | 2026-10-14 | Version 2.0 post-registration runner fix |
| `u2-real-r1` | eef5baf | 2026-10-14 | Version 2.0 real-outcome runs |
| `u23-plan-r1` | 206e028 | 2026-10-20 | Post hoc set U23: plan committed before running (start of the post hoc analyses in Fig. 1) |
| `u23-real-r1` | fb791fa | 2026-10-20 | Post hoc set U23 (real outcomes) |
| `u24-real-r1` | 8da08b3 | 2026-10-20 | Post hoc set U24 |
| `u24b-real-r1` | a2b4c34 | 2026-10-20 | Exploratory set U24b |
| `u24c-real-r1` | c0bb46a | 2026-10-21 | Post hoc set U24c |
| `c0b-exposure-r3` | d84af83 | 2026-10-21 | Confirmation cohort exposure (no outcome read) |
| `u26-real-r1` | 90ca542 | 2026-10-21 | Post hoc set U26 (discovery reference values for version 3.0) |
| `u27-power-r1` | 174939a | 2026-10-22 | Power simulation, run 1 (simulated outcomes only) |
| `v3-prereal-freeze` | 33b6c27 | 2026-10-22 | Version 3.0 first code freeze (after masked runs) |
| `u27-power-r2-plan` | 68284a7 | 2026-10-22 | Power simulation, run 2: plan and code before running |
| `u27-power-r2` | ee9c6b1 | 2026-10-22 | Power simulation, run 2: results |
| `v3-prereal-freeze-r2` | 597159d | 2026-10-22 | Version 3.0 code freeze after text revision (analysis code unchanged) |

| Tag | Commit | Date | Meaning |
|---|---|---|---|
| `v3-registration-copy-r3` | 9e660ba | 2026-10-22 | Version 3.0 registration copy (PDF and frozen code package) |
| `v3-registered` | a87dad1 | 2026-10-23 | Registration record of version 3.0 |
| `c1-eventcount-r1` | c662f24 | 2026-10-23 | Event count of the confirmation cohort (real outcomes, totals only) |
| `v3-real-r1` | 0ccd810 | 2026-10-23 | Confirmation analyses: two independent real runs |
| `u29b-checks-r1` | 04438fc | 2026-10-23 | Post-registration checks (exposure data only) |
| `u29c-plan-r1` | 5dcd130 | 2026-10-23 | Bootstrap diagnosis: plan before running |
| `u29c-diag-r1` | 9998cd5 | 2026-10-23 | Bootstrap diagnosis: results |
| `ms-draft-v4-pre2` | aecf61b | 2026-10-24 | Manuscript draft v4 used for the clean-environment reproduction of Table 1 and Figures 1–4 |
| `u29d-plan-r1` | 1fd5b3b | 2026-10-24 | Sensitivity analysis of the bootstrap intervals: plan before running |
| `u29d-r1` | fda48ba | 2026-10-24 | Sensitivity analysis of the bootstrap intervals: results |
| `ms-draft-v5-pre` | 6b77330 | 2026-10-24 | Manuscript draft v5 (content to be completed by the authors not yet filled in) |
| `u30-plan-r1` | e260cbb | 2026-10-24 | Decomposition of the aggregation effect (U30): plan before running |
| `u31f-plan-r1` | 8a9d359 | 2026-10-24 | Exploratory scenario on an unverified description of the BP-03 exclusions (U31F): plan before running |
| `u32-plan-r1` | 137d9d2 | 2026-10-24 | Unadjusted estimates and length of stay (U32): plan before running |
| `u31f-r1` | 7d562f5 | 2026-10-24 | Exploratory scenario U31F: results (Supplementary File 2) |
| `u30-r1` | 9cf7cb0 | 2026-10-24 | Decomposition of the aggregation effect: results (S11.3) |
| `u32-r1` | 39bca37 | 2026-10-24 | Unadjusted estimates and length of stay: results (S10.6, Table 1) |
| `u32-reproduce-r1` | 683b134 | 2026-10-24 | One-command re-run package for the authors, with a dry run |
| `u32-release-r1` | 6ba9f19 | 2026-10-24 | Source of the draft public code package |
| `u33-plan-r1` | 3736975 | 2026-10-24 | Compatibility with the 2020 public version of BP-03 (U33): plan before running |
| `u33-r1` | aa9fef1 | 2026-10-24 | Compatibility with the 2020 public version of BP-03: results (S11.4) |
| `u34-plan-r1` | 96770a4 | 2026-10-25 | Distance from the 15-minute limit in indeterminate cases, and intervals between readings (U34): plan before running |
| `u34-r1` | a474cc8 | 2026-10-25 | Distance from the 15-minute limit in indeterminate cases, and intervals between readings: results (S11.5) |
| `u35-plan-r1` | f4d49c2 | 2026-10-25 | Database-wide pass rates by implementation (U35): plan before running |
| `u35-r1` | 9ee581e | 2026- | Database-wide pass rates by implementation: results |

| Tag | Commit | Date | Meaning |
|---|---|---|---|
| | | 10-25 | (S11.6) |
| `ms-draft-v7-pre` | c583171 | 2026-10-26 | Manuscript draft v7 (content to be completed by the authors not yet filled in) |
| `ms-draft-v7b-pre` | c68149f | 2026-10-26 | Manuscript draft v7 rebuilt from the revised text (r12) |
| `ms-draft-v8-pre` | 680e8f5 | 2026-10-26 | Manuscript draft v8 (figures and journal format revised; content to be completed by the authors not yet filled in) |
| `ms-draft-v8b-pre` | 427bb66 | 2026-10-27 | Manuscript draft v8b (Supplementary Digital Content (S1–S12) split into core and archive) |
| `ms-draft-v8c-pre` | this draft (v8c) | 2026-10-27 | Manuscript draft v8c (editorial text revisions before finalization; content to be completed by the authors not yet filled in) |

#### A12.2 S3.2 Analyzed surgeries versus surgeries excluded for inadequate blood-pressure data

*Moved from Supplementary Digital Content (S1–S12), section S3.2 (draft v8).*

The comparison is at the surgery level: the excluded group (65 surgeries in 45 patients) may include repeat surgeries and surgeries of patients who are also in the analysis cohort, whereas the analyzed group has one surgery per patient. Excluded surgeries were similar in age, sex, procedure type, approach, and case duration; ASA physical status 4-5 was more common among excluded surgeries (fewer than 11 of the 50 with a recorded ASA class, against 2.3%). ASA was missing for 15 and case duration for 22 of the 65 excluded surgeries.

**Table S3.2a. Analyzed surgeries (n = 730) vs surgeries excluded for inadequate intraoperative BP data (n = 65)**

| Characteristic | Included | Excluded | SMD |
|---|---|---|---|
| Age, years, median (IQR) | 64 (55–73) | 62 (54–72) | 0.04 |
| Female, n (%) | 321 (44.0) | 26 (40.0) | 0.08 |
| ASA physical status, n (%) | | | |
| 1-2 | 114 (15.6) | <11 | masked |
| 3 | 599 (82.1) | 40 (80.0) | 0.05 |
| 4-5 | 17 (2.3) | <11 | masked |
| Procedure, n (%) | | | |
| Colorectal | 429 (58.8) | 36 (55.4) | 0.07 |
| Pancreatic | 184 (25.2) | 17 (26.2) | -0.02 |
| Gastric | 53 (7.3) | <11 | masked |
| Esophageal | 50 (6.8) | <11 | masked |
| Hepatobiliary | 14 (1.9) | 0 (0.0) | 0.20 |

| Characteristic | Included | Excluded | SMD |
| --- | --- | --- | --- |
| Laparoscopic or robotic, n (%) | 524 (71.8) | 45 (69.2) | 0.06 |
| Case duration, min, median (IQR) | 342 (247–495) | 339 (260–443) | -0.02 |

Case duration missing for 22 excluded surgeries (no operating-room times); ASA physical status missing for 15 excluded surgeries. Percentages and SMDs use non-missing values. Values are n (%) or median (IQR). SMD = included minus excluded.

#### A12.3 S3.3 Linear versus spline-derived quantities

*Moved from Supplementary Digital Content (S1–S12), section S3.3 (draft v8).*

The pre-specified primary analysis was the spline model, with the overall test of the spline terms ($P = 0.004$) as the primary inference. The protocol specified reporting the OR per 10 minutes, but its text did not specify the model. The analysis code committed before results were seen (commit 1d6ebee) estimated it from a separate model with a linear exposure term; because the protocol text is ambiguous, the linear estimate is labeled a secondary estimate whose model was not specified in the protocol text. Its use as the main effect summary in the text was decided after the results, including the test of non-linearity ($P = 0.556$), were seen. A summary of both sets of estimates is given in Table S3.1a [Supplement S3.1]; details are below.

**Table S3.3a. Contrasts (OR, 95% CI) and E-values (point / confidence limit; common outcome)**

| Contrast | Spline model (pre-specified primary) | Linear model (secondary) |
| --- | --- | --- |
| Per 10 minutes (spline: 10 vs 0 minutes) | 1.03 (0.82-1.29); 1.14 / 1.00 | 1.10 (1.04-1.17); 1.28 / 1.16 |
| IQR, 27 vs 2 minutes | 1.12 (0.72-1.74); 1.31 / 1.00 | 1.27 (1.10-1.46); 1.51 / 1.28 |
| 60 vs 0 minutes | 1.53 (0.83-2.83); 1.78 / 1.00 | 1.79 (1.27-2.51); 2.01 / 1.51 |

Spline knots at 1, 15, and 74 minutes (23rd, 63rd, and 92nd percentiles of the exposure); reference 0 minutes. Spline contrasts were computed with rms::contrast and verified by an independent calculation (design-matrix difference × coefficients; variance as the quadratic form of the model covariance matrix), which agreed to machine precision (maximum difference 2.2e-16).

**Table S3.3b. Standardized risks by g-computation (1,000 bootstrap replicates; spline knots fixed)**

| Quantity | Spline model (pre-specified primary) | Linear model (secondary) |
| --- | --- | --- |
| Risk if all had 0 minutes | 22.3% (17.8 to 27.3) | 21.3% (17.8 to 25.0) |
| Risk if all had 15 minutes | 23.0% (19.7 to 26.5) | 23.4% (20.4 to 26.7) |
| Risk if all had 30 minutes | 24.4% (19.7 to 29.7) | 25.7% (22.5 to 29.0) |
| Risk if all had 60 minutes | 29.0% (22.9 to 36.2) | 30.5% (25.9 to 36.3) |
| Risk difference, 15 vs 0 minutes | 0.8 (-4.0 to 5.4) | 2.1 (0.9 to 3.4) |
| Risk difference, 30 vs 0 minutes | 2.1 (-5.5 to 10.1) | 4.4 (1.9 to 7.1) |
| Risk difference, 60 vs 0 minutes | 6.8 (-2.6 to 16.2) | 9.2 (3.8 to 15.5) |
| Average risk difference per additional 10 minutes | 0.9 (-1.1 to 3.0) | 1.5 (0.6 to 2.4) |

Risk differences are in percentage points. The spline model uses two degrees of freedom for the exposure and gives wider intervals; point estimates are in the same direction.

#### A12.4 S3.6 Specification curve: details of all specifications

*Moved from Supplementary Digital Content (S1–S12), section S3.6 (draft v8).*

The specification-details file (576 rows; aggregate values only) lists, for each original specification: the analytic choices (threshold, metric, blood-pressure source, artifact range, carry-forward limit, model), family (continuous or binary), effect scale (per IQR, per SD where the IQR was 0, or exposed vs unexposed with the cut-off), sample size, number of events, convergence, OR with 95% CI and P value, the OR with 95% CI per SD of the exposure for continuous specifications (the pre-specified scale, columns or_sd, lo_sd, hi_sd), and, for inverse-probability-weighted specifications, the largest absolute standardized mean difference after weighting, whether balance failed (≥0.1), the maximum and 99th percentile of the weights, and the effective sample size overall and by exposure group. The post hoc spline extension (216 specifications) is in a separate file of the same form. Both were added during pre-submission review. Implementation notes: the monitoring source of each surgery is chosen by counting arterial flowsheet records (rows; a mean-pressure row and a systolic/diastolic row at the same time count separately), with at least 10 rows needed to use the arterial line; in specifications with the strict artifact range (40-160 mmHg) the source is re-derived after filtering, whereas the 'arterial only' and 'cuff only' subsets use the source assigned in the primary exposure, so in a few strict-range specifications a surgery in the 'arterial only' subset may use cuff readings.

#### A12.5 S3.7 Figures of the discovery cohort

*Moved from Supplementary Digital Content (S1–S12), section S3.7 (draft v8).*

**Figure S3.7a.** Adjusted association between cumulative minutes with MAP below 65 mmHg and prolonged stay (prolonged postoperative stay or in-hospital death): pre-specified primary analysis, restricted cubic spline with three knots (at 1, 15, and 74 minutes, marked on the x axis), adjusted for all model covariates. The line shows the OR relative to 0 minutes and the shaded band its pointwise 95% CI, shown up to the 95th percentile of exposure (91 minutes). Overall test $P = 0.004$; test of non-linearity $P = 0.556$ (no evidence of departure from linearity, but the test has limited power). Pointwise intervals relative to 0 minutes are wide and should not be used to identify a threshold. The lower panel shows the number of surgeries in each exposure interval (bins with fewer than 11 surgeries merged with a neighbouring bin): the first, darker bar shows surgeries with 0 minutes ($n = 149$); the last bar spans 70–91 minutes; surgeries above the 95th percentile are given as a count.

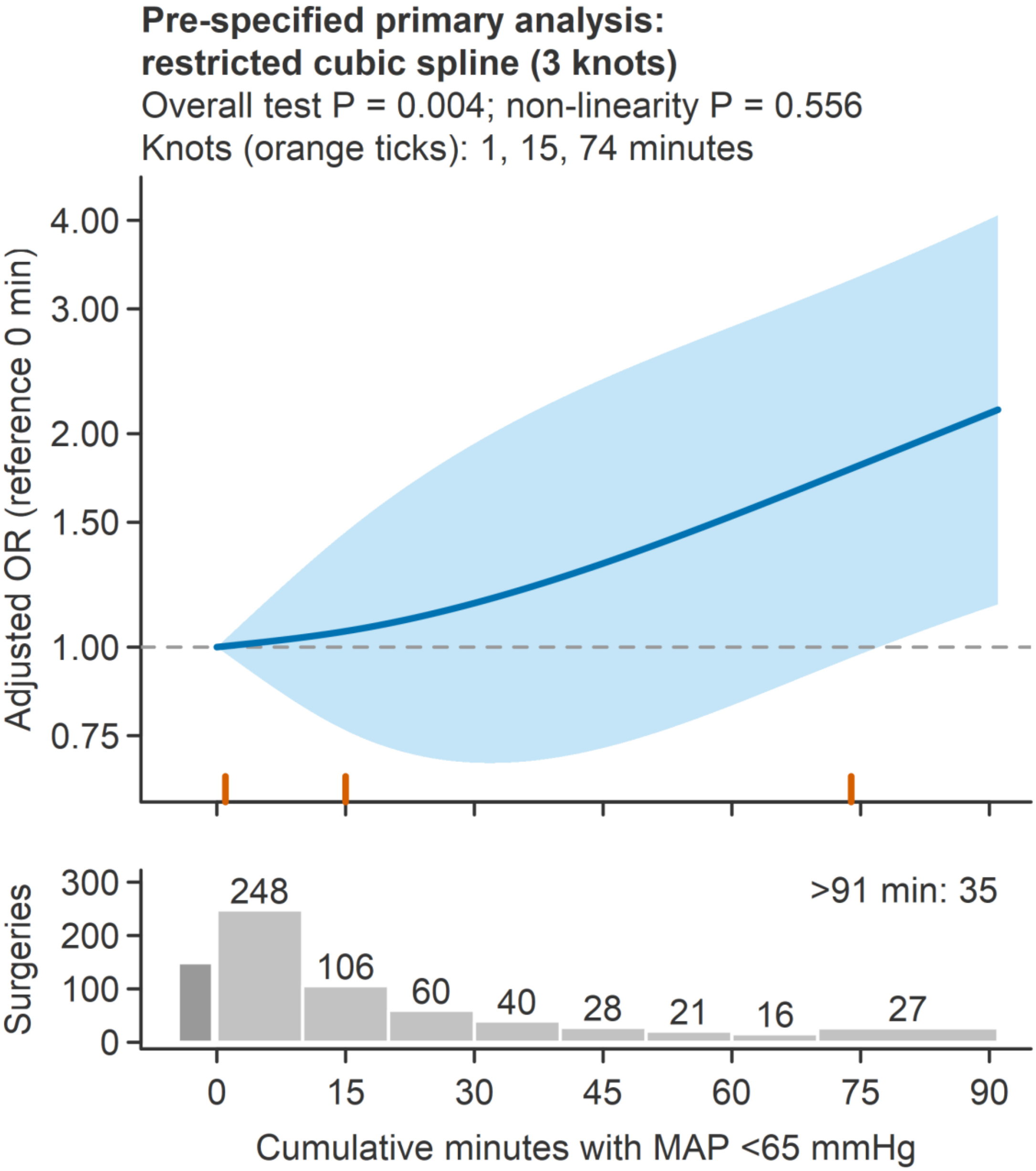

**Figure S3.7b.** Pre-specified primary analysis (spline model), the secondary linear estimate, pre-specified sensitivity analyses, and pre-specified secondary and exploratory outcomes. Squares show ORs and lines 95% CIs; rows are grouped by effect unit, shown in brackets ([per 10 min], [per IQR], or [binary], exposed vs unexposed). The hollow square marks the inverse-probability-weighting analysis whose balance diagnostics failed (not interpretable). Post hoc analyses are shown in Supplementary Figure S3.7i. Hazard-ratio analyses, the negative-control exposure, and the analysis excluding emergent procedures (uninformative because emergency surgery could not be identified in MOVER) are reported in the Supplement.

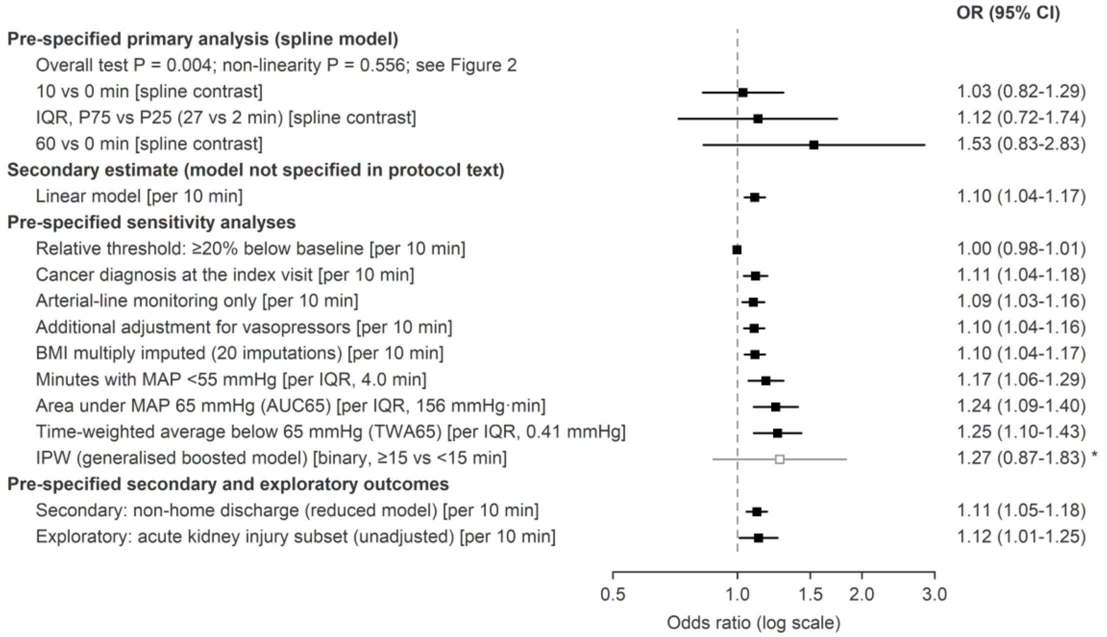

**Figure S3.7c.** Specification curve for all 576 specifications, on the pre-specified scales. (A) 216 specifications with a continuous exposure (logistic regression; ORs per SD of the exposure). (B) 360 specifications with a binary exposure (any episode of ≥5 minutes, or inverse-probability weighting; ORs for exposed vs unexposed); hollow gray points are inverse-probability-weighted specifications whose balance failed (largest standardized mean difference after weighting ≥0.1). ORs are ranked, with 95% CIs. Blue: $P < 0.05$ in the direction of the median effect; vermilion: $P < 0.05$ in the opposite direction; gray: $P \geq 0.05$. The hollow circle marks the specification matching the primary exposure definition (linear term). Below each panel: the analytic choices. Inset: the pre-specified summary across all 576 specifications (median OR, number of specifications significant in the direction of the median, and combined Z), with all three P values from the same 2,000 parametric-bootstrap replicates under the null (Monte Carlo standard errors in brackets); because continuous and binary specifications are on different scales, the median OR has no single interpretation. The grouped summaries with continuous exposures per IQR (post hoc) are shown in Supplementary Figure S3.7f.

**Pre-specified summary, all 576 specifications (continuous exposures per SD, binary exposed vs unexposed: the scales differ)**

All specifications: median OR 1.19 (P = 0.077, MCSE 0.006); significant 116/576 (P = 0.020, MCSE 0.003); combined Z 25.2 (P = 0.034, MCSE 0.004)

All three P values from the same 2,000 parametric-bootstrap replicates under the null (seed 20261009)

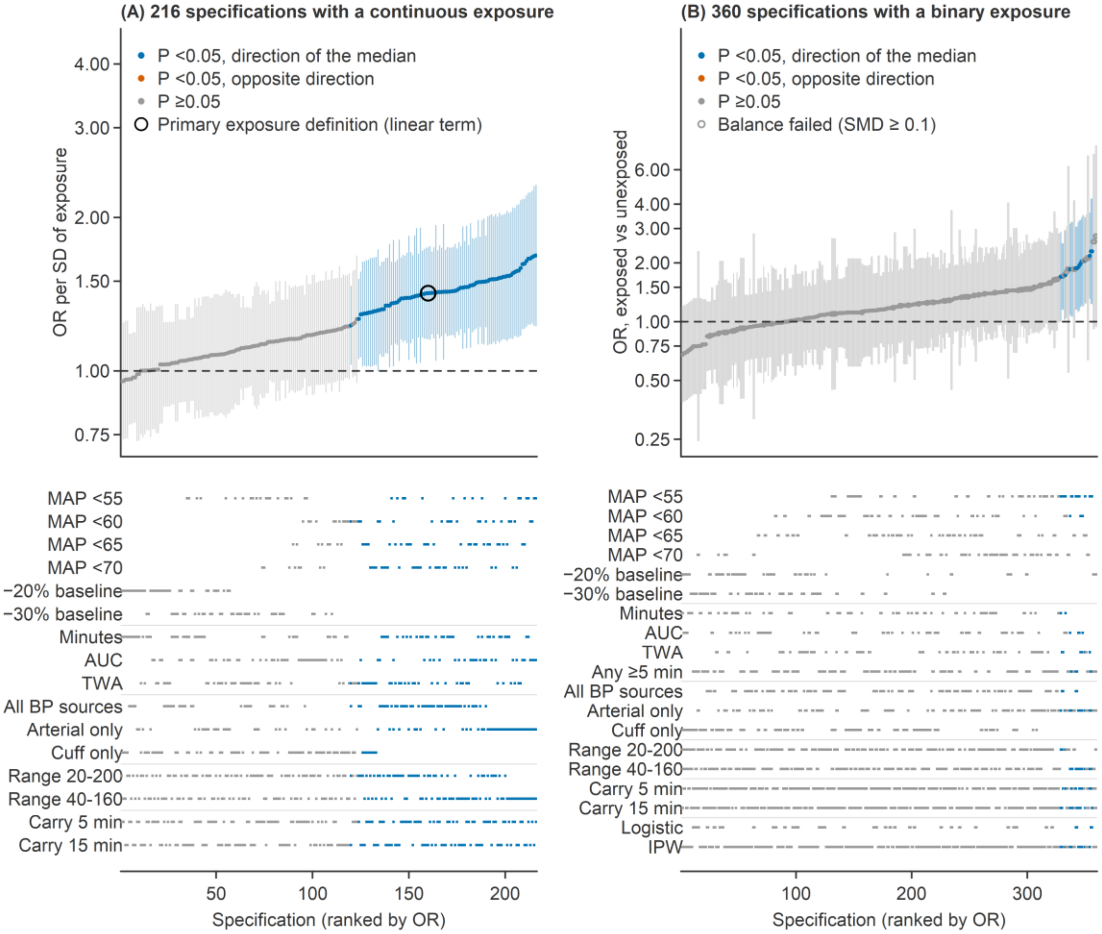

**Figure S3.7d.** Module F plasmode simulation: five-minute medians (D3) in the main scenarios (target OR 1.10 per 10 minutes, covariate effects as specified; 1,000 replicates per scenario). Rows: mechanism through which simulated outcomes depended on the reference blood-pressure series (M1, cumulative minutes with MAP below 65 mmHg; M2, minutes beyond 15; M3, a saturating function of minutes; M4, area under 65 mmHg; M5, minutes in episodes shorter than 3 minutes; M6, minutes in episodes of at least 10 minutes; M7, minutes below 65 mmHg in the first 30 minutes of arterial monitoring). Columns: base populations (P1, MOVER arterial-line population of Module A; P2, VitalDB arterial-line population of Module A; P3 and P4, full arterial-line populations of MOVER and VitalDB; P3s and P4s, random subsamples of 750 patients drawn afresh from P3 and P4 in each replicate). (A) True attenuation of the log OR per 10 minutes, $\kappa = \theta\_D3 / \theta\_reference$ (upper number), and the proportion of replicates in which the version 1.1 rule declared a negligible change (lower number). (B) Relative efficiency, RE_lin: ratio of the expected Wald $\chi^2$ statistics for the association, D3 over reference. Colors follow a diverging scale centred on 1 (A, 0.75–1.10; B, 0.70–1.10). * The cap on $\beta$ bound, so the achieved OR was below 1.10 (Supplementary Table S4.5c). Scenarios without an effect (M0) are not shown because $\kappa$ and RE_lin are undefined. All scenarios and versions are in Supplementary Table S4.5b.

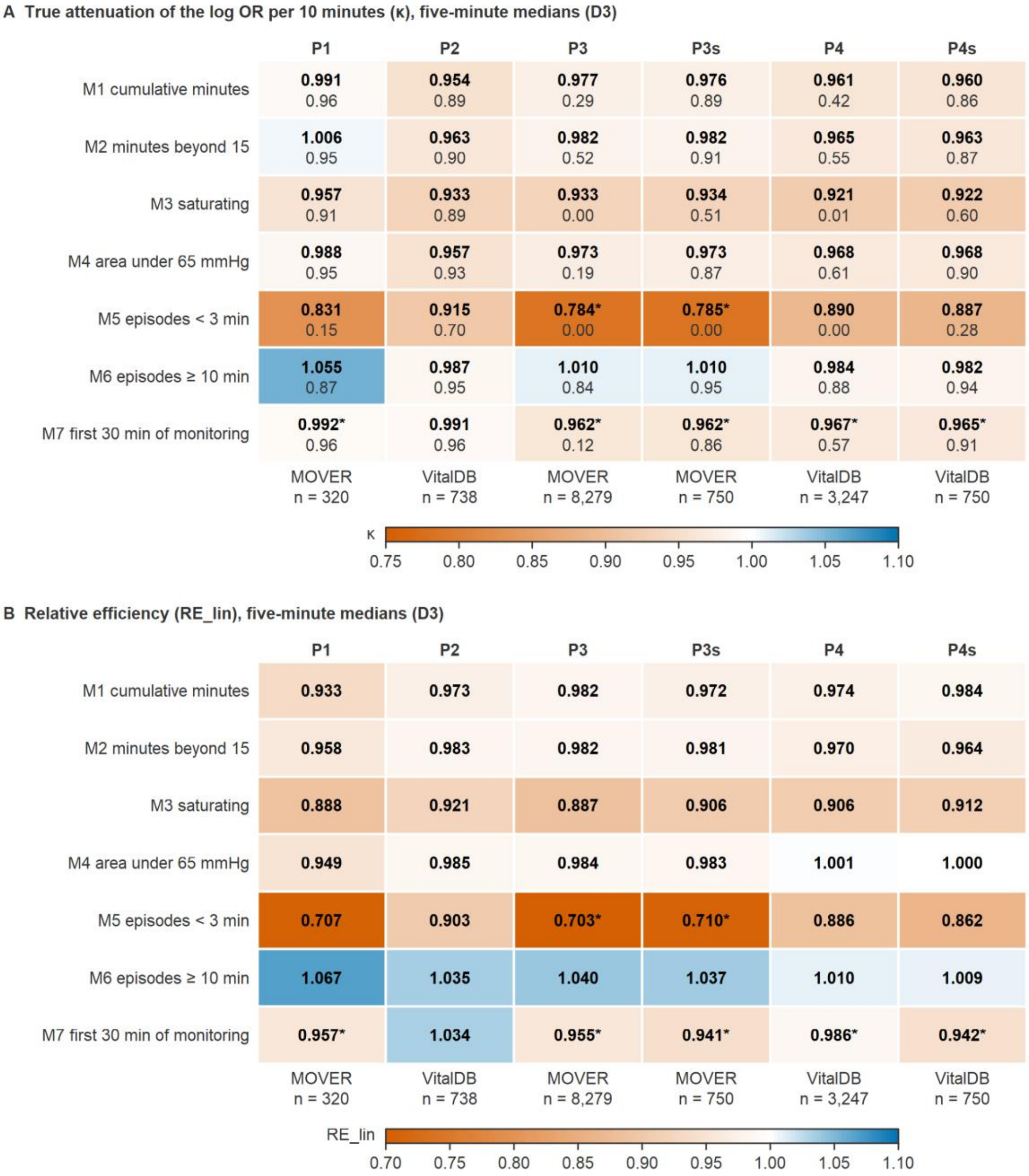

**Figure S3.7e.** Calibration of the primary (spline) model: bootstrap optimism-corrected (200 replicates). The Hosmer-Lemeshow test is based on apparent predictions.

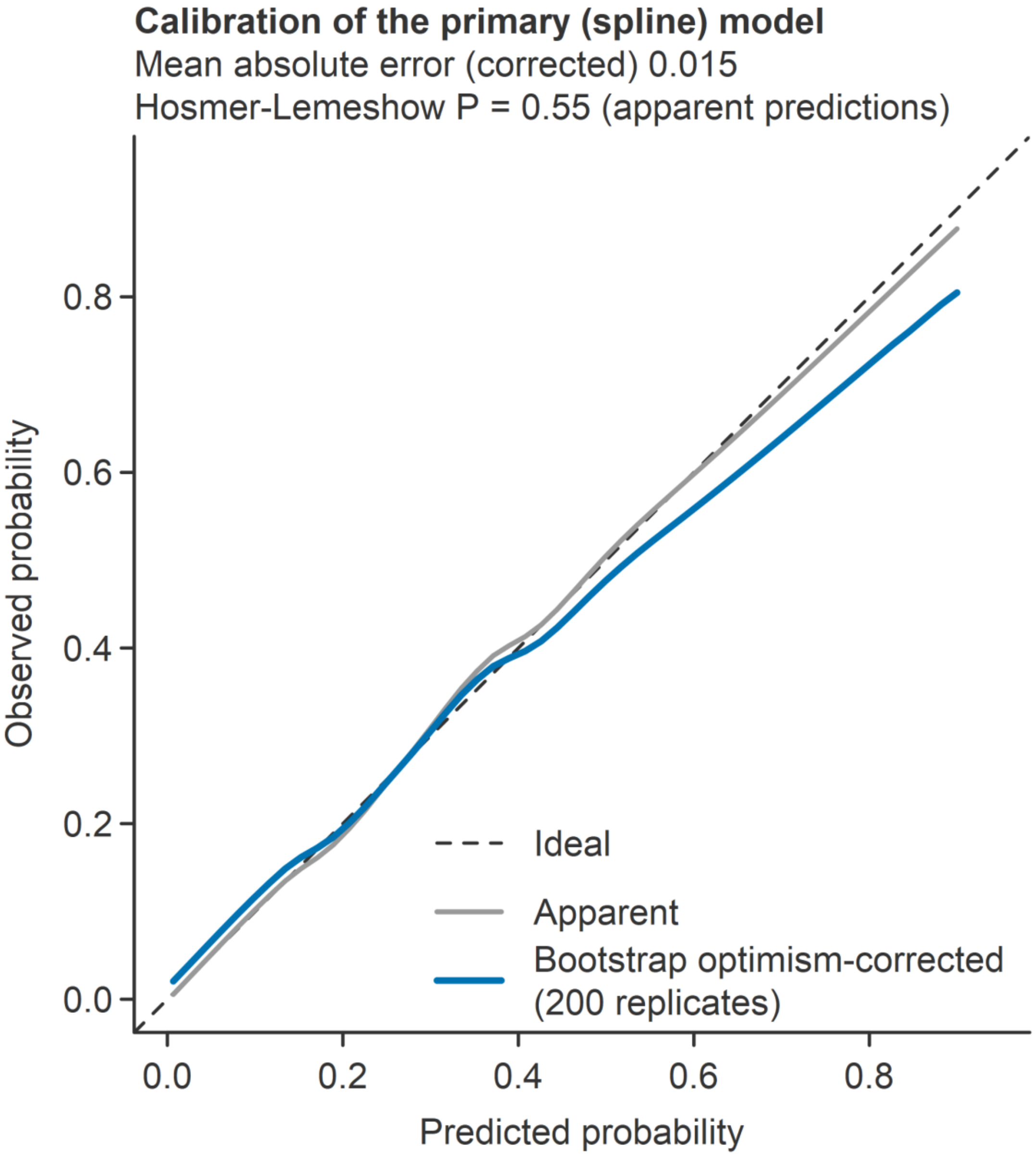

**Figure S3.7f.** Specification curve grouped by exposure scale (post hoc). Left: the 216 specifications with a continuous exposure, ORs per IQR of the exposure (per SD where the IQR was 0, shown with a different symbol). Right: the 360 specifications with a binary exposure, ORs for exposed vs unexposed; hollow gray points are inverse-probability-weighted specifications whose balance failed (largest standardized mean difference after weighting ≥0.1). Colors as in Figure S3.7c. Insets: median OR, number of significant specifications, and combined Z for each group, and for binary specifications after excluding those whose balance failed, with P values from 2,000 parametric-bootstrap replicates under the null (Monte Carlo standard errors in brackets).

**Grouped by exposure scale, continuous exposures per IQR (post hoc)**

(A) Continuous, per IQR: median OR 1.12 (P = 0.028, MCSE 0.004); significant 94/216 (P = 0.004, MCSE 0.001); combined Z 25.8 (P = 0.003, MCSE 0.001)

(B) Binary: median OR 1.17 (P = 0.227, MCSE 0.009); significant 22/360 (P = 0.197, MCSE 0.009); combined Z 11.9 (P = 0.191, MCSE 0.009)

(B) Binary, excluding balance failed: median OR 1.14 (P = 0.328, MCSE 0.011); significant 18/283 (P = 0.180, MCSE 0.009); combined Z 9.2 (P = 0.268, MCSE 0.010)

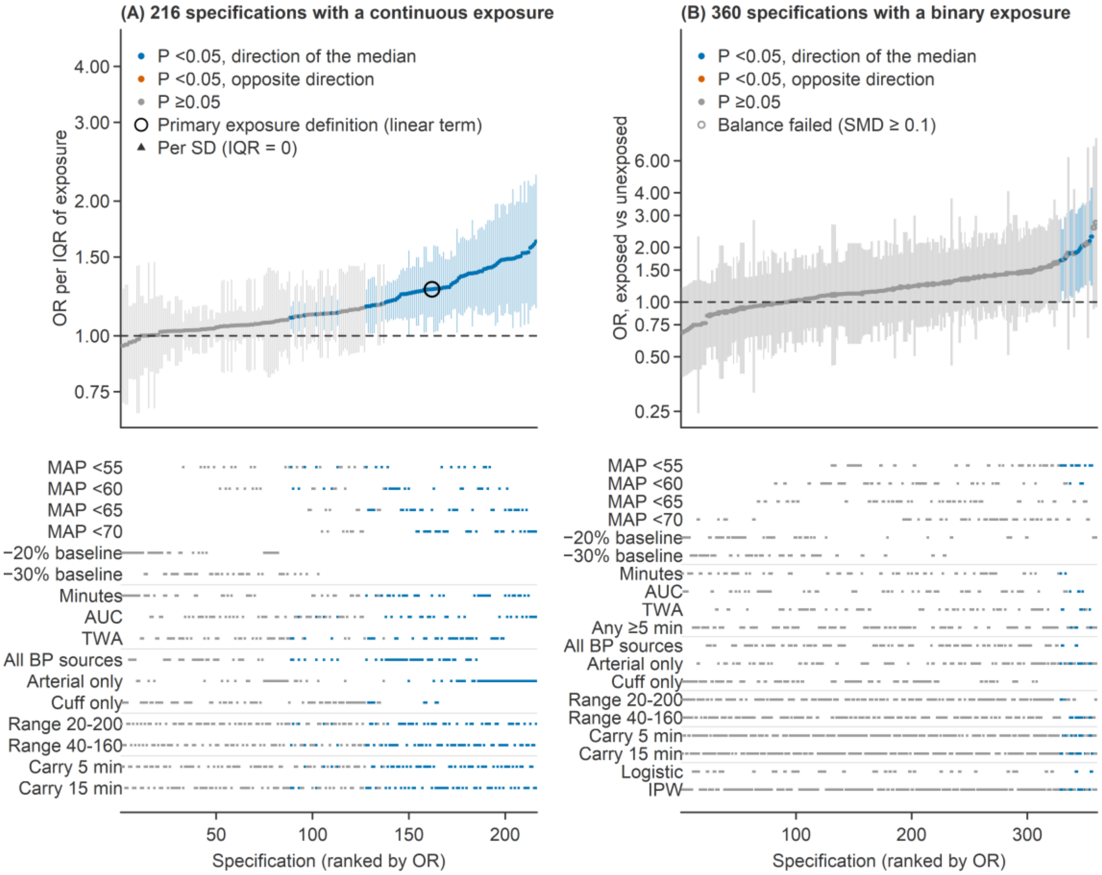

**Figure S3.7g.** Assumed causal structure. Bold nodes are adjusted for in the primary model. Severity and surgical complexity are unmeasured; case duration is adjusted for as a proxy for complexity. Vasopressors, fluids, and transfusion lie on paths from hypotension to the outcome and were not adjusted for in the primary model. Under this graph the primary adjustment set is not sufficient: backdoor paths remain open through illness severity, surgical complexity, and intraoperative blood loss (dagitty). The dashed arrow (hypotension to case duration) is outside the acyclic graph and indicates possible over-adjustment by case duration.

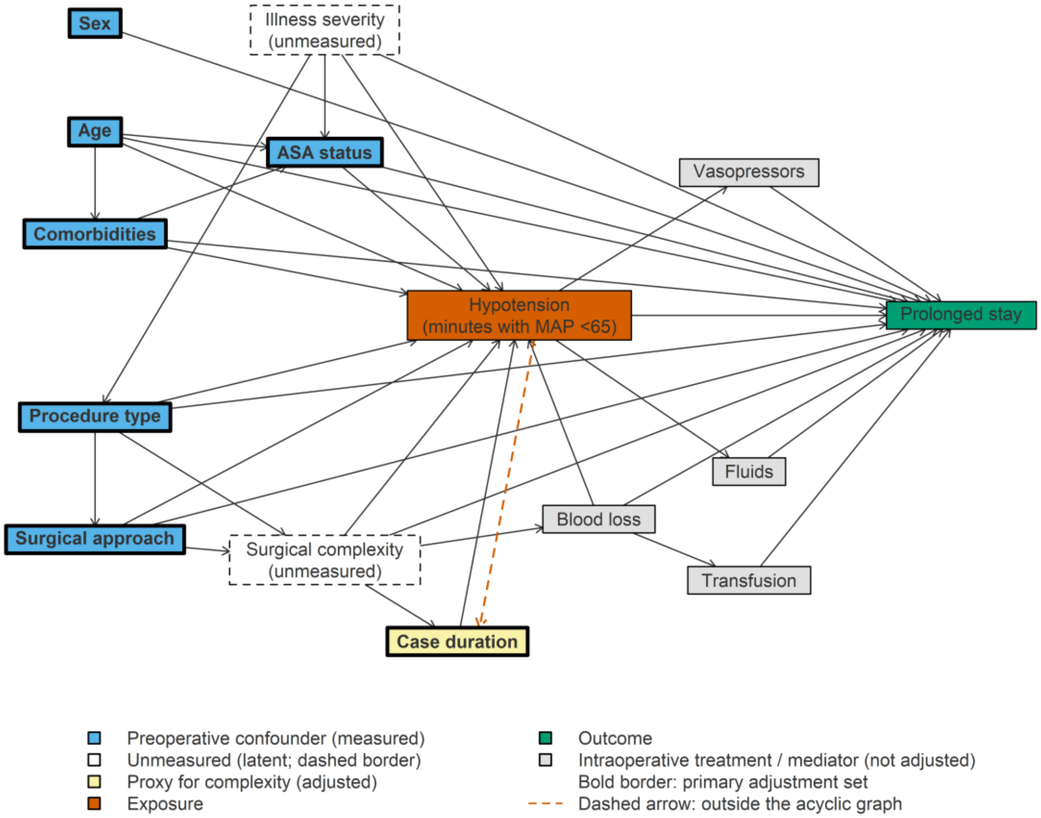

**Figure S3.7h.** Extension (post hoc), not part of the 576 original specifications or their null distribution: the 216 continuous-exposure specifications refitted with a restricted cubic spline. ORs for the 75th versus 25th percentile of exposure with 95% CIs, in the same order as the continuous panel of Supplementary Figure S3.7f; blue indicates an overall spline test $P < 0.05$.

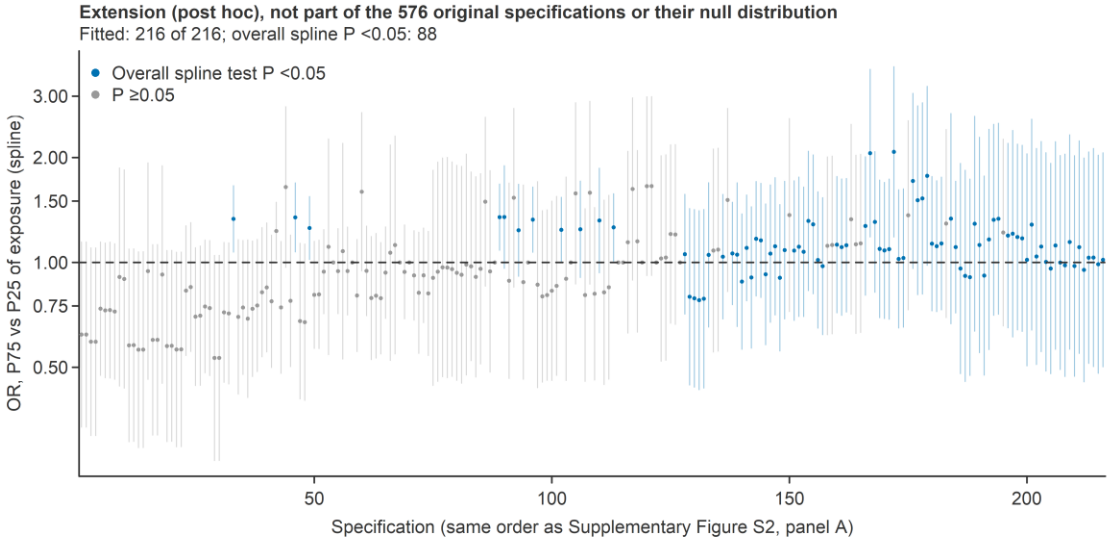

**Figure S3.7i.** Post hoc analyses (decided after the results were seen, including those added during pre-submission review). Squares show ORs and lines 95% CIs; rows are grouped by effect unit, shown in brackets ([per 10 min], [per IQR], or [binary], exposed vs unexposed). Hazard-ratio analyses, the regression of log length of stay, and the negative-control exposure are not on the OR scale or not used as evidence and are reported in the Supplementary Material text; rows that only reproduce the primary estimate are omitted.

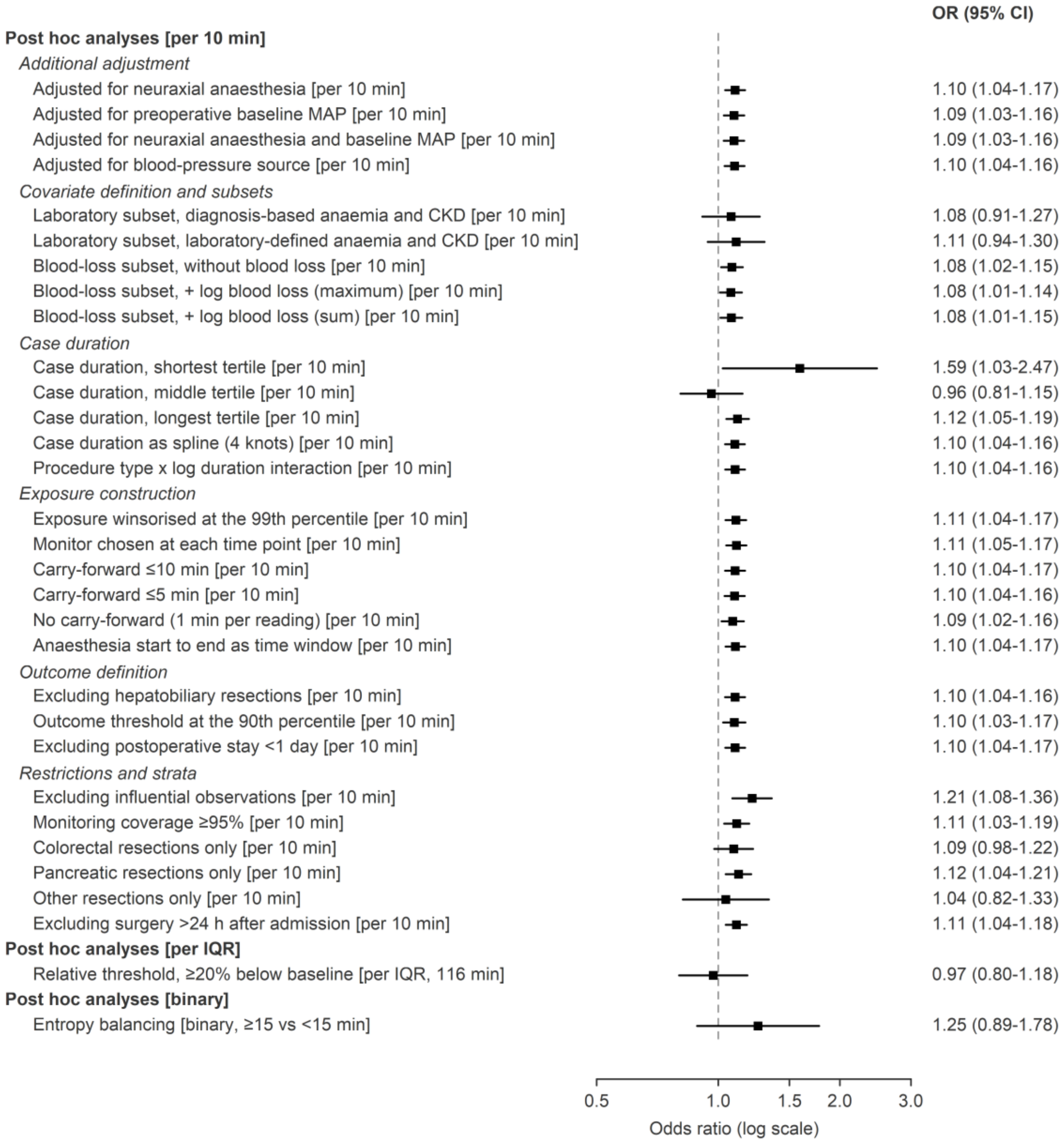

#### A12.6 S4.2 Version 1.1: additional results

*Moved from Supplementary Digital Content (S1–S12), section S4.2 (draft v8).*

For a day-14 outcome (stay longer than 14 days or in-hospital death), the MOVER estimate rested on 44 events (against 16 parameters in the spline model) and is unstable (OR per 10 minutes 1.11, 1.03–1.19); in VitalDB (141 events) it was 1.01 (0.94–1.10). The longest continuous episode, adjusted for cumulative minutes, showed no clear independent association (OR per 5 minutes 1.03, 0.82–1.30, in MOVER; 0.96, 0.74–1.25, in VitalDB). In VitalDB, the E-value was 1.18 (confidence limit 1.00) for the linear OR per 10 minutes and 1.55 (1.00) for 60 versus 0 minutes.

#### Module A: secondary estimands

| Cohort | Version (phases) | Ratio of ORs per 10 minutes (95% CI) | Rule | Bootstrap failures | Average risk difference per 10 minutes, version − reference (95% CI) |
| --- | --- | --- | --- | --- | --- |
| MOVER | D1 (phases 0–2) | 0.9987 (0.9970–0.9997) | changed (CI excludes 1) | 0 / 2,000 | −0.0002 (−0.0005 to −0.0001) |
| MOVER | D2 (phases 0–4) | 0.9961 (0.9916–0.9994) | changed (CI excludes 1) | 0 / 2,000 | −0.0007 (−0.0014 to −0.0001) |
| MOVER | D3 (phases 0–4) (primary) | 0.995 (0.984–1.004) | negligible | 0 / 2,000 | −0.0008 (−0.0026 to 0.0007) |
| MOVER | D4 (phases 0–4) | 0.995 (0.984–1.004) | negligible | 0 / 2,000 | −0.0009 (−0.0027 to 0.0007) |
| VitalDB | R1 (phase 0) | 1.002 (0.995–1.009) | negligible | 0 / 2,000 | 0.0004 (−0.0009 to 0.0018) |
| VitalDB | D1 (phases 0–2) | 1.001 (0.994–1.009) | negligible | 0 / 2,000 | 0.0002 (−0.0012 to 0.0017) |
| VitalDB | D2 (phases 0–4) | 1.000 (0.991–1.009) | negligible | 0 / 2,000 | −0.0001 (−0.0017 to 0.0016) |
| VitalDB | D3 (phases 0–4) (primary) | 0.997 (0.984–1.010) | negligible | 0 / 2,000 | −0.0007 (−0.0030 to 0.0019) |
| VitalDB | D4 (phases 0–4) | 0.998 (0.985–1.012) | negligible | 0 / 2,000 | −0.0004 (−0.0028 to 0.0022) |

Reference ORs per 10 minutes (point estimates): MOVER 1.08 (1.25 for ≥ 15 versus < 15 minutes); VitalDB 1.06 (1.09). Reference: per-minute series (MOVER) or native signal (VitalDB). Ratios to four decimals for MOVER D1 and D2 because the upper CI limit is 1.000 at three decimals. Risk differences are proportions (0.0010 = 0.1 percentage point), by g-computation within the same paired bootstrap.

#### Module A: OR for ≥ 15 versus < 15 minutes by version and phase (point estimates)

| Cohort | Version | Phase 0 | Phase 1 | Phase 2 | Phase 3 | Phase 4 |
|---|---|---|---|---|---|---|
| MOVER | D1 | 1.37 | 1.31 | 1.33 | — | — |
| MOVER | D2 | 1.06 | 1.18 | 1.30 | 1.33 | 1.13 |
| MOVER | D3 | 1.16 | 1.27 | 1.26 | 1.13 | 1.13 |
| MOVER | D4 | 1.16 | 1.19 | 1.26 | 1.13 | 1.13 |
| VitalDB | R1 | 1.14 | — | — | — | — |
| VitalDB | D1 | 1.10 | 1.21 | 1.17 | — | — |
| VitalDB | D2 | 1.20 | 1.20 | 1.13 | 1.42 | 1.05 |
| VitalDB | D3 | 1.19 | 1.11 | 1.11 | 1.27 | 1.09 |
| VitalDB | D4 | 1.21 | 1.16 | 1.11 | 1.26 | 1.11 |

Reference: MOVER 1.25; VitalDB 1.09. Pre-specified as point estimates only, not averaged and without CIs.

#### Module B: numbers of surgeries (built / complete covariates)

| Population | Built | Complete covariates |
| --- | --- | --- |
| Primary (colorectal, gastric, pancreatic) | 1,363 | 1,326 |
| Secondary (five groups) | 1,619 | 1,572 |
| Sensitivity: one random surgery kept for patients with several | 1,365 | 1,328 |
| Sensitivity: diagnoses classed 'uncertain' added | 1,396 | 1,358 |
| Sensitivity: diagnoses classed 'sensitivity' added | 1,398 | 1,361 |
| Sensitivity: both of the above added | 1,431 | 1,393 |
| Sensitivity: procedure names classed 'sensitivity' added | 1,370 | 1,333 |
| Sensitivity: emergency surgery excluded (emop = 1) | 1,282 | 1,254 |

#### Module B: primary comparison (linear OR per 10 minutes)

| Comparison | MOVER OR (95% CI) | VitalDB OR (95% CI) | VitalDB / MOVER (95% CI) | Classification |
| --- | --- | --- | --- | --- |
| Primary: common minimal model | 1.10 (1.04–1.17) | 1.06 (0.99–1.13) | 0.957 (0.878–1.042) | inconclusive |
| Secondary: each cohort's full model (classification for reference only) | 1.10 (1.04–1.17) | 1.05 (0.98–1.12) | 0.951 (0.873–1.037) | inconclusive |
| Common minimal model without ASA class | 1.11 (1.05–1.17) | 1.06 (0.99–1.13) | 0.953 (0.875–1.038) | inconclusive |

MOVER used the anesthesia window (n = 730); VitalDB the primary cohort (n = 1,326). The CI of the ratio assumes independent cohorts. Pre-specified classification (ii): same direction, VitalDB CI including 1 with an upper limit at or above the MOVER estimate.

#### Module B: VitalDB primary analysis (full model; spline knots 1.00, 15.00 and 73.90 minutes)

| Population | n | Spline overall P | Non-linearity P | OR per 10 minutes | 10 vs 0 minutes | 30 vs 0 minutes | 60 vs 0 minutes |
| --- | --- | --- | --- | --- | --- | --- | --- |
| Primary | 1,326 | 0.358 | 0.859 | 1.05 (0.98–1.12) | 1.03 (0.87–1.23) | 1.12 (0.77–1.64) | 1.30 (0.84–2.04) |
| Secondary (five groups) | 1,572 | 0.157 | 0.693 | 1.06 (1.00–1.12) | 1.03 (0.88–1.20) | 1.11 (0.79–1.58) | 1.34 (0.89–2.01) |

#### Module B: sensitivity populations (full model)

| Population | n | Spline overall P | Non-linearity P | OR per 10 minutes (95% CI) |
|---|---|---|---|---|
| One random surgery kept for patients with several | 1,328 | 0.343 | 0.938 | 1.05 (0.98–1.12) |
| Diagnoses classed 'uncertain' added | 1,358 | 0.336 | 0.966 | 1.05 (0.98–1.12) |
| Diagnoses classed 'sensitivity' added | 1,361 | 0.351 | 0.919 | 1.05 (0.98–1.12) |
| Both of the above added | 1,393 | 0.389 | 0.988 | 1.05 (0.98–1.11) |
| Procedure names classed 'sensitivity' added | 1,333 | 0.396 | 0.883 | 1.05 (0.98–1.12) |
| Emergency surgery excluded | 1,254 | 0.361 | 0.742 | 1.05 (0.98–1.12) |

#### Module B: adjustments available only in VitalDB

| Adjustment | n | Spline overall P | Non-linearity P | OR per 10 minutes (95% CI) |
|---|---|---|---|---|
| (a) Preoperative hemoglobin and creatinine (continuous) | 1,326 | 0.407 | 0.799 | 1.05 (0.98–1.12) |
| (b) Intraoperative blood loss, log(1 + mL) (surgeries with a record) | 1,013 | 0.717 | 0.984 | 1.03 (0.96–1.10) |
| (c) Transfusion, ephedrine, phenylephrine and epinephrine (possible mediators) | 1,326 | 0.717 | 0.687 | 1.03 (0.95–1.10) |

#### Module B: models without ASA class

| Model | n | Spline overall P | Non-linearity P | OR per 10 minutes (95% CI) |
|---|---|---|---|---|
| VitalDB primary cohort, full model without ASA class | 1,326 | 0.367 | 0.850 | 1.05 (0.98–1.12) |
| MOVER primary analysis (operating-room window), without ASA class | 730 | 0.002 | 0.751 | 1.11 (1.05–1.17) |
| (Reference) MOVER primary model with ASA class, as reported | 730 | 0.004 | 0.556 | 1.10 (1.04–1.17) |

#### Module B: specification curves restricted to the 384 specifications reproducible in VitalDB (continuous exposures per SD; 2,000 null replicates)

| Set | Specifications | Median OR | P (median) | Significant in the direction of the median | P (number) | Stouffer Z | P (Z) |
|---|---|---|---|---|---|---|---|
| VitalDB, all specifications | 384 | 1.12 | 0.125 | 82 | 0.028 | 18.61 | 0.084 |
| VitalDB, excluding weighted specifications with SMD ≥ 0.1 after weighting | 354 | 1.12 | 0.126 | 74 | 0.034 | 17.77 | 0.091 |
| MOVER, 384-specification subset, per SD (comparison with VitalDB) | 384 | 1.319 | 0.013 | 116 | 0.009 | 29.86 | 0.007 |
| MOVER, 384-specification subset, per IQR (reference) | 384 | 1.253 | 0.020 | 116 | 0.009 | 29.86 | 0.007 |
| (Reference) MOVER, all 576 specifications, per SD, as reported | 576 | 1.187 | 0.077 | 116 | 0.020 | 25.17 | 0.034 |

The verification of the MOVER subset's null distribution against the archived 2,000 replicates was not performed by the frozen code because of a scoping error; a separate check in a new process, without changing the frozen code or rerunning the analysis, found the replicates identical (Supplementary File 2).

#### Module C: day-14 outcome (stay longer than 14 days or in-hospital death)

| Cohort | n | Events | Spline overall P | OR per 10 minutes (95% CI) |
| --- | --- | --- | --- | --- |
| MOVER (primary model) | 730 | 44 | 0.006 | 1.11 (1.03–1.19) |
| VitalDB (Module B primary model) | 1,326 | 141 | 0.919 | 1.01 (0.94–1.10) |

#### Module C: longest continuous episode with MAP below 65 mmHg (per 5 minutes; adjusted for cumulative minutes and the Module A covariates; reference series)

| Cohort | Reference | Included | Excluded (truncated episode) | Events | OR per 5 minutes of the longest episode (95% CI) |
| --- | --- | --- | --- | --- | --- |
| MOVER | R1 | 266 | 37 | 87 | 1.03 (0.82–1.30) |
| VitalDB | R-hi | 666 | 71 | 198 | 0.96 (0.74–1.25) |

#### Module D: E-values (common outcome)

| Cohort | E-value, linear OR per 10 minutes (confidence limit) | E-value, 60 vs 0 minutes (confidence limit) |
| --- | --- | --- |
| MOVER (primary model, n = 730) | 1.28 (1.16) | 1.78 (1.00) |
| VitalDB (Module B primary model, n = 1,326) | 1.18 (1.00) | 1.55 (1.00) |

#### Module D: strength of measured covariates (risk-ratio scale; association with exposure / with outcome / bias factor B)

| Covariate | MOVER | VitalDB |
| --- | --- | --- |
| Age above median | 1.02 / 1.18 / 1.00 | 1.40 / 1.19 / 1.05 |
| Female sex | 1.04 / 1.03 / 1.00 | 1.11 / 1.17 / 1.02 |
| ASA class 3–5 | 1.36 / 1.95 / 1.15 | 1.06 / 1.27 / 1.01 |
| Non-colorectal procedure | 1.98 / 1.73 / 1.26 | 1.43 / 1.36 / 1.09 |
| Laparoscopic or robotic | 1.71 / 1.08 / 1.03 | 1.23 / 1.14 / 1.02 |
| Case duration above median | 2.30 / 2.77 / 1.57 | 1.60 / 2.03 / 1.24 |
| Hypertension | 1.25 / 1.17 / 1.03 | 1.17 / 1.08 / 1.01 |
| Diabetes | 1.60 / 1.69 / 1.18 | 1.05 / 1.10 / 1.00 |
| Chronic kidney disease (MOVER, diagnosis) / eGFR < 60 (VitalDB) | 1.06 / 1.71 / 1.02 | 1.16 / 1.23 / 1.03 |
| Anemia (MOVER, diagnosis; VitalDB, laboratory) | 1.14 / 1.05 / 1.01 | 1.53 / 1.28 / 1.08 |

#### A12.7 S4.3 Measurement error in the full arterial-line populations

*Moved from Supplementary Digital Content (S1–S12), section S4.3 (draft v8).*

Methods are described in Supplement S4.1. The populations comprised one adult arterial-line surgery per patient in each database (MOVER, earliest surgery; VitalDB, smallest case identifier, because VitalDB has no absolute dates): MOVER 8,303 patients, of whom 8,292 had exposure computable under all versions and phases; VitalDB 3,325 patients. In the full databases, episodes shorter than 3 minutes accounted for 65.4% (MOVER) and 83.1% (VitalDB) of the minutes lost under D3, and 55.6% and 81.0% under D1.

#### Table S4.3a. Measurement error in cumulative minutes with MAP below 65 mmHg: Module A populations (first batch) and full arterial-line populations

| Cohort | Version | Signed error, first batch | Signed error, full database | Mean absolute error, first batch | Mean absolute error, full database | Misclassified at 15 minutes, first batch | Misclassified at 15 minutes, full database |
| --- | --- | --- | --- | --- | --- | --- | --- |
| MOVER | D1 | 0.27 | 0.18 | 3.52 | 2.93 | 5.7% | 4.8% |
| MOVER | D2 | 0.45 | 0.31 | 6.00 | 4.76 | 7.6% | 7.7% |
| MOVER | D3 | −6.03 | −3.94 | 6.75 | 5.04 | 7.8% | 7.2% |
| MOVER | D4 | −6.07 | −3.95 | 6.77 | 5.05 | 7.9% | 7.3% |
| VitalDB | D1 | −0.42 | −0.35 | 2.25 | 2.09 | 6.2% | 4.4% |
| VitalDB | D2 | −0.15 | −0.12 | 3.48 | 3.17 | 8.8% | 6.8% |
| VitalDB | D3 | −2.49 | −2.07 | 3.60 | 3.26 | 7.0% | 6.5% |
| VitalDB | D4 | −2.90 | −2.46 | 3.80 | 3.44 | 7.4% | 6.8% |

Errors in minutes, version minus reference, on time observed under both series, averaged over phases. First batch: the Module A populations (MOVER n = 320; VitalDB n = 745). Full database: first adult arterial-line surgery per patient (MOVER 8,292 of 8,303 patients with exposure computable under all versions and phases; VitalDB 3,325). Exposure data only; post hoc and descriptive. Misclassified at 15 minutes: proportion of patients on the other side of a 15-minute cut-off than under the reference.

#### A12.8 S4.4 Collinearity diagnostics

*Moved from Supplementary Digital Content (S1–S12), section S4.4 (draft v8).*

**Table S4.4a. Collinearity diagnostics: generalized variance inflation factors (exposure and covariate data only)**

#### Table S4.4b. Full model (main MOVER cohort, n = 730; VitalDB primary cohort, n = 1,326)

| Term | Main MOVER cohort: df | Main MOVER cohort: GVIF | Main MOVER cohort: GVIF^(1/(2·df)) | VitalDB primary cohort: df | VitalDB primary cohort: GVIF | VitalDB primary cohort: GVIF^(1/(2·df)) |
| --- | --- | --- | --- | --- | --- | --- |
| Age | 1 | 1.090 | 1.044 | 1 | 1.176 | 1.084 |
| Female sex | 1 | 1.037 | 1.018 | 1 | 1.045 | 1.022 |
| ASA class (3 categories) | 2 | 1.193 | 1.045 | 2 | 1.075 | 1.018 |
| Procedure group | 4 | 2.200 | 1.104 | 2 | 2.093 | 1.203 |
| Laparoscopic or robotic | 1 | 1.359 | 1.166 | 1 | 1.648 | 1.284 |
| Log case duration | 1 | 1.755 | 1.325 | 1 | 1.937 | 1.392 |
| Hypertension | 1 | 1.350 | 1.162 | 1 | 1.137 | 1.066 |
| Diabetes | 1 | 1.276 | 1.130 | 1 | 1.036 | 1.018 |
| Chronic kidney disease | 1 | 1.093 | 1.045 | 1 | 1.085 | 1.041 |
| Anemia | 1 | 1.118 | 1.057 | 1 | 1.194 | 1.093 |
| Exposure (minutes with MAP < 65 mmHg) | 2 | 1.567 | 1.119 | 2 | 1.271 | 1.062 |

#### Table S4.4c. Common minimal model

| Term | Main MOVER cohort: df | Main MOVER cohort: GVIF | Main MOVER cohort: GVIF^(1/(2·df)) | VitalDB primary cohort: df | VitalDB primary cohort: GVIF | VitalDB primary cohort: GVIF^(1/(2·df)) |
| --- | --- | --- | --- | --- | --- | --- |
| Age | 1 | 1.080 | 1.039 | 1 | 1.147 | 1.071 |
| Female sex | 1 | 1.032 | 1.016 | 1 | 1.034 | 1.017 |
| ASA class (3 categories) | 2 | 1.179 | 1.042 | 2 | 1.042 | 1.010 |
| Procedure group | 4 | 2.110 | 1.098 | 2 | 2.002 | 1.190 |
| Laparoscopic or robotic | 1 | 1.358 | 1.165 | 1 | 1.571 | 1.254 |
| Log case duration | 1 | 1.688 | 1.299 | 1 | 1.905 | 1.380 |
| Hypertension | 1 | 1.265 | 1.125 | 1 | 1.123 | 1.060 |
| Diabetes | 1 | 1.257 | 1.121 | 1 | 1.032 | 1.016 |
| Exposure (minutes with MAP < 65 mmHg) | 1 | 1.396 | 1.182 | 1 | 1.201 | 1.096 |

#### Table S4.4d. Module A model (MOVER arterial-line, n = 320; VitalDB arterial-line, n = 738)

| Term | MOVER arterial-line: df | MOVER arterial-line: GVIF | MOVER arterial-line: GVIF^(1/(2·df)) | VitalDB arterial-line: df | VitalDB arterial-line: GVIF | VitalDB arterial-line: GVIF^(1/(2·df)) |
| --- | --- | --- | --- | --- | --- | --- |
| Age | 1 | 1.091 | 1.044 | 1 | 1.055 | 1.027 |
| ASA class (3 categories) | 2 | 1.102 | 1.025 | 2 | 1.072 | 1.018 |
| Procedure group | 4 | 1.505 | 1.052 | 2 | 2.047 | 1.196 |
| Laparoscopic or robotic | 1 | 1.191 | 1.091 | 1 | 1.669 | 1.292 |
| Log case duration | 1 | 1.449 | 1.204 | 1 | 1.432 | 1.197 |
| Exposure (minutes with MAP < 65 mmHg) | 1 | 1.249 | 1.118 | 1 | 1.217 | 1.103 |

GVIF following Fox and Monette; $GVIF^{1/(2 \cdot df)}$ is comparable with the square root of the VIF for single-degree-of-freedom terms. The exposure was a restricted cubic spline (knots 1.00, 15.00 and 73.90 minutes) in the full model and linear in the other models. Pre-specified threshold: $GVIF^{1/(2 \cdot df)} > 2.24$ (about $\sqrt{5}$); no covariate exceeded it (largest 1.392, log case duration, full model, VitalDB primary cohort). Computed before registration of version 2.0, without outcome data.

### A12.9 S4.5 Version 2.0: additional results

*Moved from Supplementary Digital Content (S1–S12), section S4.5 (draft v8).*

Module H in all four populations is given in Supplementary Table S4.5a, Module F in Supplementary Table S4.5b and Supplementary Figure S4.6c, Module E in Supplementary Table S4.5h and Supplementary Figure S4.6a, Module I in Supplementary Table S4.5o and Supplementary Figure S4.6b, and the sensitivity models without case duration or ASA class in Supplementary Table S4.5s.

**Table S4.5a. Module H: all hypotension metrics in the four populations**

| Population | Metric | IQR (unit) | OR per IQR (95% CI) | C statistic (95% CI) |
|---|---|---|---|---|
| MOVER arterial-line population (n = 320; 104 events) | H1 Cumulative minutes < 65 | 44.00 | 1.41 (1.07–1.85) | 0.764 (0.728–0.837) |
| MOVER arterial-line population (n = 320; 104 events) | H2 Minutes beyond 15 | 35.00 | 1.33 (1.06–1.67) | 0.765 (0.728–0.837) |
| MOVER arterial-line population (n = 320; 104 events) | H3 log(1 + minutes) | 1.99 | 1.43 (0.89–2.30) | 0.755 (0.719–0.829) |
| MOVER arterial-line population (n = 320; 104 events) | H4 Area under 65 mmHg | 294.50 | 1.45 (1.11–1.89) | 0.765 (0.729–0.836) |
| MOVER arterial-line population (n = 320; 104 events) | H5 Minutes < 55 | 8.00 | 1.42 (1.13–1.80) | 0.765 (0.729–0.837) |
| MOVER arterial-line population (n = 320; 104 events) | H6 Minutes in episodes < 3 min | 12.25 | 1.22 (0.86–1.75) | 0.753 (0.715–0.827) |
| MOVER arterial-line population (n = 320; 104 events) | H7 Minutes in episodes ≥ 10 min | 10.00 | 1.17 (1.02–1.34) | 0.762 (0.725–0.835) |
| MOVER arterial-line population (n = 320; 104 events) | H8 Minutes < 65 in first 30 min of monitoring | 7.00 | 1.12 (0.85–1.46) | 0.751 (0.715–0.826) |
| VitalDB arterial-line population (n = 738; 219 events) | H1 Cumulative minutes < 65 | 19.62 | 1.11 (0.95–1.30) | 0.698 (0.660–0.744) |
| VitalDB arterial-line population (n = 738; 219 events) | H2 Minutes beyond 15 | 8.88 | 1.06 (0.98–1.15) | 0.698 (0.660–0.744) |
| VitalDB arterial-line population (n = 738; 219 events) | H3 log(1 + minutes) | 1.55 | 1.16 (0.89–1.51) | 0.697 (0.660–0.742) |
| VitalDB arterial-line | H4 Area under 65 mmHg | 117.92 | 1.14 (0.99– | 0.701 |

| Population | Metric | IQR (unit) | OR per IQR (95% CI) | C statistic (95% CI) |
| --- | --- | --- | --- | --- |
| population (n = 738; 219 events) | | | 1.32) | (0.663–0.746) |
| VitalDB arterial-line population (n = 738; 219 events) | H5 Minutes < 55 | 2.79 | 1.10 (0.99–1.22) | 0.700 (0.663–0.746) |
| VitalDB arterial-line population (n = 738; 219 events) | H6 Minutes in episodes < 3 min | 8.28 | 1.06 (0.90–1.25) | 0.695 (0.658–0.742) |
| VitalDB arterial-line population (n = 738; 219 events) | H7 Minutes in episodes ≥ 10 min | 0 (per 10 minutes) | 1.14 (0.93–1.38) | 0.697 (0.660–0.745) |
| VitalDB arterial-line population (n = 738; 219 events) | H8 Minutes < 65 in first 30 min of monitoring | 7.03 | 1.08 (0.87–1.35) | 0.694 (0.658–0.741) |
| Main MOVER cohort (n = 730; 183 events) | H1 Cumulative minutes < 65 | 24.75 | 1.27 (1.10–1.46) | 0.772 (0.745–0.821) |
| Main MOVER cohort (n = 730; 183 events) | H2 Minutes beyond 15 | 11.75 | 1.13 (1.05–1.21) | 0.772 (0.745–0.821) |
| Main MOVER cohort (n = 730; 183 events) | H3 log(1 + minutes) | 2.22 | 1.45 (1.04–2.04) | 0.765 (0.738–0.815) |
| Main MOVER cohort (n = 730; 183 events) | H4 Area under 65 mmHg | 156.50 | 1.24 (1.09–1.40) | 0.771 (0.744–0.819) |
| Main MOVER cohort (n = 730; 183 events) | H5 Minutes < 55 | 4.00 | 1.17 (1.06–1.29) | 0.767 (0.740–0.816) |
| VitalDB primary cohort (n = 1,326; 339 events) | H1 Cumulative minutes < 65 | 18.00 | 1.09 (0.97–1.23) | 0.710 (0.686–0.746) |
| VitalDB primary cohort (n = 1,326; 339 events) | H2 Minutes beyond 15 | 6.00 | 1.04 (0.99–1.08) | 0.710 (0.686–0.747) |
| VitalDB primary cohort (n = 1,326; 339 events) | H3 log(1 + minutes) | 1.70 | 1.08 (0.88–1.31) | 0.708 (0.685–0.746) |
| VitalDB primary cohort (n = 1,326; 339 events) | H4 Area under 65 mmHg | 130.75 | 1.15 (1.02–1.29) | 0.713 (0.688–0.749) |
| VitalDB primary cohort (n = 1,326; 339 events) | H5 Minutes < 55 | 3.00 | 1.10 (1.01–1.20) | 0.713 (0.687–0.750) |

| Population | Metric | ΔAIC | Lowest AIC (% of resamples) | LR test, metric added to H1 (P) | LR test, H1 added to metric (P) | Within 2 AIC units of best |
|---|---|---|---|---|---|---|
| MOVER arterial-line population (n = 320; 104 events) | H1 Cumulative minutes < 65 | 0.00 | 4.2 | — | — | no |
| MOVER arterial-line population (n = 320; 104 events) | H2 Minutes beyond 15 | −0.09 | 12.6 | 0.762 | 0.954 | no |
| MOVER arterial-line population (n = 320; 104 events) | H3 log(1 + minutes) | 3.60 | 1.3 | 0.608 | 0.049 | no |
| MOVER arterial-line population (n = 320; 104 events) | H4 Area under 65 mmHg | −1.60 | 8.7 | 0.198 | 0.808 | yes |
| MOVER arterial-line population (n = 320; 104 events) | H5 Minutes < 55 | −3.30 | 61.2 | 0.055 | 0.540 | yes |
| MOVER arterial-line population (n = 320; 104 events) | H6 Minutes in episodes < 3 min | 4.64 | 1.1 | 0.505 | 0.024 | no |
| MOVER arterial-line population (n = 320; 104 events) | H7 Minutes in episodes ≥ 10 min | 0.87 | 10.2 | 0.608 | 0.286 | no |
| MOVER arterial-line population (n = 320; 104 events) | H8 Minutes < 65 in first 30 min of monitoring | 5.23 | 0.9 | 0.827 | 0.022 | no |
| VitalDB arterial-line population (n = 738; 219 events) | H1 Cumulative minutes < 65 | 0.00 | 1.8 | — | — | yes |
| VitalDB arterial-line population (n = 738; 219 events) | H2 Minutes beyond 15 | −0.13 | 8.1 | 0.709 | 0.946 | yes |
| VitalDB arterial-line population (n = 738; 219 events) | H3 log(1 + minutes) | 0.71 | 7.8 | 0.971 | 0.400 | no |
| VitalDB arterial-line population (n = 738; 219 events) | H4 Area under 65 mmHg | −1.63 | 23.2 | 0.158 | 0.550 | yes |
| VitalDB arterial-line population (n = 738; 219 events) | H5 Minutes < 55 | −1.55 | 33.7 | 0.206 | 0.819 | yes |
| VitalDB arterial-line population (n = 738; 219 events) | H6 Minutes in episodes < 3 min | 1.35 | 6.6 | 0.586 | 0.199 | no |
| VitalDB arterial-line population (n = 738; 219 events) | H7 Minutes in episodes ≥ 10 min | 0.24 | 12.8 | 0.673 | 0.516 | yes |
| VitalDB arterial-line population (n = 738; 219 events) | H8 Minutes < 65 in first 30 min of monitoring | 1.33 | 6.0 | 0.981 | 0.249 | no |

| Population | Metric | ΔAIC | Lowest AIC (% of resamples) | LR test, metric added to H1 (P) | LR test, H1 added to metric (P) | Within 2 AIC units of best |
|---|---|---|---|---|---|---|
| Main MOVER cohort (n = 730; 183 events) | H1 Cumulative minutes < 65 | 0.00 | 18.1 | — | — | yes |
| Main MOVER cohort (n = 730; 183 events) | H2 Minutes beyond 15 | −0.02 | 28.8 | 0.777 | 0.813 | yes |
| Main MOVER cohort (n = 730; 183 events) | H3 log(1 + minutes) | 7.05 | 2.6 | 0.823 | 0.008 | no |
| Main MOVER cohort (n = 730; 183 events) | H4 Area under 65 mmHg | −0.22 | 28.3 | 0.275 | 0.323 | yes |
| Main MOVER cohort (n = 730; 183 events) | H5 Minutes < 55 | 1.26 | 22.1 | 0.201 | 0.089 | yes |
| VitalDB primary cohort (n = 1,326; 339 events) | H1 Cumulative minutes < 65 | 0.00 | 1.7 | — | — | no |
| VitalDB primary cohort (n = 1,326; 339 events) | H2 Minutes beyond 15 | −0.28 | 8.0 | 0.572 | 0.850 | no |
| VitalDB primary cohort (n = 1,326; 339 events) | H3 log(1 + minutes) | 1.51 | 3.8 | 0.603 | 0.183 | no |
| VitalDB primary cohort (n = 1,326; 339 events) | H4 Area under 65 mmHg | −3.68 | 48.6 | 0.033 | 0.360 | yes |
| VitalDB primary cohort (n = 1,326; 339 events) | H5 Minutes < 55 | −3.18 | 38.0 | 0.075 | 0.989 | yes |

Each metric was entered alone as a linear term per IQR in the cohort's model (Module A model in the arterial-line populations; full model in the main MOVER cohort and the VitalDB primary cohort). ΔAIC is the AIC of the metric's model minus that of the H1 model. C statistics with 95% bootstrap CIs. Lowest AIC: proportion of 2,000 bootstrap resamples in which the metric had the lowest AIC among the metrics compared in that population. LR: likelihood-ratio tests of adding the metric to the H1 model and of adding H1 to the metric's model (— for H1 itself). Within 2 AIC units of best: indistinguishable from the metric with the lowest AIC (pre-specified rule). Pre-specified rule for a preferred metric: ΔAIC ≤ −4 and lowest AIC in ≥ 70% of resamples; no metric met it in any population, and no preference was replicated. H6–H8 require continuous arterial data and were computed only in the arterial-line populations. Bootstrap failures: 0.0% in all four populations (1 resample in the MOVER arterial-line population failed only the stability check).

##### Table S4.5b. Module F: performance of the version 1.1 procedure in every scenario and version

Scenarios 1–48: six populations (P1 = MOVER arterial-line population of Module A, n = 320; P2 = VitalDB arterial-line population, n = 738; P3 and P4 = full arterial-line populations, n = 8,279 and 3,247; P3s and P4s = random subsamples of 750 drawn afresh in each replicate) × eight mechanisms (M0 no effect; M1 cumulative minutes < 65 mmHg; M2 minutes beyond 15; M3 saturating; M4 area under 65 mmHg; M5 minutes in episodes < 3 minutes; M6 minutes in episodes ≥ 10 minutes; M7 minutes in the first 30 minutes of arterial monitoring), target OR 1.10 per 10 minutes, covariate effects $\gamma$ as specified. Scenarios 49–60: M1 and M5 at a target OR of 1.25. Scenarios 61–64: M1 and M5 in P1 and P2 with $\gamma = 0$. 1,000 replicates per scenario; R1 (per-minute series) only in the VitalDB populations, against the native signal.

##### Table S4.5c. True values, coverage, relative efficiency and the regression-calibration prediction

| Scenario | Population | Mechanism | Target OR | $\gamma$ | Achieved OR | Version | True $\kappa$ (MCSE) | True $\rho$ | Coverage (MCSE) | RE_lin (MCSE) | λc prediction error |
|---|---|---|---|---|---|---|---|---|---|---|---|
| 1 | P1 | M0 | 1.10 | as specified | — | D1 | undefined (M0) | 1.000 | 0.980 (0.004) | undefined (M0) | 0.0000 |
| 1 | P1 | M0 | 1.10 | as specified | — | D2 | undefined (M0) | 1.000 | 0.967 (0.006) | undefined (M0) | 0.0000 |
| 1 | P1 | M0 | 1.10 | as specified | — | D3 | undefined (M0) | 1.000 | 0.959 (0.006) | undefined (M0) | 0.0000 |
| 1 | P1 | M0 | 1.10 | as specified | — | D4 | undefined (M0) | 1.000 | 0.957 (0.006) | undefined (M0) | 0.0000 |
| 2 | P1 | M1 | 1.10 | as specified | 1.100 | D1 | 0.985 (0.000) | 0.999 | 0.980 (0.004) | 1.007 (0.001) | 0.0001 |
| 2 | P1 | M1 | 1.10 | as specified | 1.100 | D2 | 0.950 (0.001) | 0.995 | 0.990 (0.003) | 1.004 (0.001) | 0.0001 |
| 2 | P1 | M1 | 1.10 | as specified | 1.100 | D3 | 0.991 (0.004) | 0.999 | 0.952 (0.007) | 0.933 (0.012) | 0.0009 |
| 2 | P1 | M1 | 1.10 | as specified | 1.100 | D4 | 0.991 (0.004) | 0.999 | 0.955 (0.007) | 0.931 (0.012) | 0.0009 |
| 3 | P1 | M2 | 1.10 | as specified | 1.100 | D1 | 0.986 (0.000) | 0.999 | 0.979 (0.005) | 1.008 (0.001) | 0.0001 |
| 3 | P1 | M2 | 1.10 | as specified | 1.100 | D2 | 0.950 (0.001) | 0.995 | 0.978 (0.005) | 1.006 (0.001) | 0.0002 |
| 3 | P1 | M2 | 1.10 | as specified | 1.100 | D3 | 1.006 (0.004) | 1.001 | 0.944 (0.007) | 0.958 (0.011) | 0.0005 |
| 3 | P1 | M2 | 1.10 | as specified | 1.100 | D4 | 1.007 (0.004) | 1.001 | 0.943 (0.007) | 0.958 (0.011) | 0.0005 |
| 4 | P1 | M3 | 1.10 | as specified | 1.100 | D1 | 0.985 (0.000) | 0.999 | 0.972 (0.005) | 1.009 (0.001) | 0.0001 |
| 4 | P1 | M3 | 1.10 | as specified | 1.100 | D2 | 0.951 (0.001) | 0.995 | 0.974 (0.005) | 1.010 (0.001) | 0.0002 |
| 4 | P1 | M3 | 1.10 | as specified | 1.100 | D3 | 0.957 (0.004) | 0.996 | 0.975 (0.005) | 0.888 (0.009) | 0.0041 |
| 4 | P1 | M3 | 1.10 | as specified | 1.100 | D4 | 0.958 (0.004) | 0.996 | 0.971 (0.005) | 0.887 (0.009) | 0.0041 |
| 5 | P1 | M4 | 1.10 | as specified | 1.100 | D1 | 0.986 (0.000) | 0.999 | 0.977 (0.005) | 1.007 (0.001) | 0.0001 |
| 5 | P1 | M4 | 1.10 | as specified | 1.100 | D2 | 0.950 (0.001) | 0.995 | 0.975 (0.005) | 1.006 (0.001) | 0.0001 |
| 5 | P1 | M4 | 1.10 | as specified | 1.100 | D3 | 0.988 (0.004) | 0.999 | 0.961 (0.006) | 0.949 (0.010) | 0.0012 |
| 5 | P1 | M4 | 1.10 | as specified | 1.100 | D4 | 0.988 (0.004) | 0.999 | 0.963 (0.006) | 0.949 (0.010) | 0.0012 |
| 6 | P1 | M5 | 1.10 | as specified | 1.100 | D1 | 0.985 (0.000) | 0.998 | 0.970 (0.005) | 1.008 (0.001) | 0.0000 |
| 6 | P1 | M5 | 1.10 | as specified | 1.100 | D2 | 0.948 (0.001) | 0.995 | 0.979 (0.005) | 0.999 (0.001) | 0.0001 |
| 6 | P1 | M5 | 1.10 | as specified | 1.100 | D3 | 0.831 (0.005) | 0.984 | 0.978 (0.005) | 0.707 (0.008) | 0.0163 |
| 6 | P1 | M5 | 1.10 | as specified | 1.100 | D4 | 0.831 (0.005) | 0.984 | 0.978 (0.005) | 0.704 (0.008) | 0.0164 |
| 7 | P1 | M6 | 1.10 | as specified | 1.100 | D1 | 0.985 (0.000) | 0.999 | 0.980 (0.004) | 1.004 (0.001) | 0.0001 |
| 7 | P1 | M6 | 1.10 | as specified | 1.100 | D2 | 0.950 (0.001) | 0.996 | 0.989 (0.003) | 1.000 (0.001) | 0.0001 |
| 7 | P1 | M6 | 1.10 | as specified | 1.100 | D3 | 1.055 (0.004) | 1.005 | 0.968 (0.006) | 1.067 (0.012) | 0.0049 |
| 7 | P1 | M6 | 1.10 | as specified | 1.100 | D4 | 1.056 (0.004) | 1.005 | 0.968 (0.006) | 1.067 (0.012) | 0.0050 |
| 8 | P1 | M7 | 1.10 | as specified | 1.076* | D1 | 0.986 (0.000) | 0.999 | 0.984 (0.004) | 1.003 (0.000) | 0.0001 |
| 8 | P1 | M7 | 1.10 | as specified | 1.076* | D2 | 0.951 (0.001) | 0.996 | 0.982 (0.004) | 1.001 (0.001) | 0.0001 |
| 8 | P1 | M7 | 1.10 | as specified | 1.076* | D3 | 0.992 (0.005) | 0.999 | 0.967 (0.006) | 0.957 (0.011) | 0.0007 |
| 8 | P1 | M7 | 1.10 | as specified | 1.076* | D4 | 0.992 (0.005) | 0.999 | 0.964 (0.006) | 0.957 (0.011) | 0.0007 |
| 9 | P2 | M0 | 1.10 | as specified | — | D1 | undefined (M0) | 1.000 | 0.959 (0.006) | undefined (M0) | 0.0002 |
| 9 | P2 | M0 | 1.10 | as specified | — | D2 | undefined (M0) | 1.000 | 0.962 (0.006) | undefined (M0) | 0.0002 |
| 9 | P2 | M0 | 1.10 | as specified | — | D3 | undefined (M0) | 1.000 | 0.959 (0.006) | undefined (M0) | 0.0000 |
| 9 | P2 | M0 | 1.10 | as specified | — | D4 | undefined (M0) | 1.000 | 0.953 (0.007) | undefined (M0) | 0.0001 |
| 9 | P2 | M0 | 1.10 | as specified | — | R1 | undefined (M0) | 1.000 | 0.960 (0.006) | undefined (M0) | 0.0002 |
| 10 | P2 | M1 | 1.10 | as specified | 1.100 | D1 | 0.965 (0.002) | 0.996 | 0.962 (0.006) | 1.007 (0.005) | 0.0004 |

| Scenario | Population | Mechanism | Target OR | $\gamma$ | Achieved OR | Version | True $\kappa$ (MCSE) | True $\rho$ | Coverage (MCSE) | RE_lin (MCSE) | $\lambda c$ prediction error |
|---|---|---|---|---|---|---|---|---|---|---|---|
| 10 | P2 | M1 | 1.10 | as specified | 1.100 | D2 | 0.940 (0.002) | 0.994 | 0.950 (0.007) | 1.010 (0.005) | 0.0006 |
| 10 | P2 | M1 | 1.10 | as specified | 1.100 | D3 | 0.954 (0.004) | 0.995 | 0.960 (0.006) | 0.973 (0.009) | 0.0004 |
| 10 | P2 | M1 | 1.10 | as specified | 1.100 | D4 | 0.970 (0.004) | 0.997 | 0.957 (0.006) | 0.971 (0.009) | 0.0003 |
| 10 | P2 | M1 | 1.10 | as specified | 1.100 | R1 | 0.980 (0.002) | 0.998 | 0.957 (0.006) | 1.003 (0.005) | 0.0003 |
| 11 | P2 | M2 | 1.10 | as specified | 1.100 | D1 | 0.960 (0.002) | 0.996 | 0.965 (0.006) | 0.989 (0.005) | 0.0001 |
| 11 | P2 | M2 | 1.10 | as specified | 1.100 | D2 | 0.935 (0.002) | 0.993 | 0.955 (0.007) | 0.992 (0.005) | 0.0002 |
| 11 | P2 | M2 | 1.10 | as specified | 1.100 | D3 | 0.963 (0.004) | 0.996 | 0.954 (0.007) | 0.983 (0.009) | 0.0004 |
| 11 | P2 | M2 | 1.10 | as specified | 1.100 | D4 | 0.979 (0.004) | 0.998 | 0.957 (0.006) | 0.982 (0.009) | 0.0006 |
| 11 | P2 | M2 | 1.10 | as specified | 1.100 | R1 | 0.976 (0.002) | 0.998 | 0.963 (0.006) | 0.988 (0.005) | 0.0001 |
| 12 | P2 | M3 | 1.10 | as specified | 1.100 | D1 | 0.958 (0.002) | 0.996 | 0.960 (0.006) | 0.974 (0.006) | 0.0002 |
| 12 | P2 | M3 | 1.10 | as specified | 1.100 | D2 | 0.934 (0.002) | 0.994 | 0.971 (0.005) | 0.975 (0.006) | 0.0000 |
| 12 | P2 | M3 | 1.10 | as specified | 1.100 | D3 | 0.933 (0.005) | 0.994 | 0.966 (0.006) | 0.921 (0.009) | 0.0022 |
| 12 | P2 | M3 | 1.10 | as specified | 1.100 | D4 | 0.946 (0.005) | 0.995 | 0.972 (0.005) | 0.913 (0.009) | 0.0024 |
| 12 | P2 | M3 | 1.10 | as specified | 1.100 | R1 | 0.973 (0.002) | 0.998 | 0.958 (0.006) | 0.973 (0.006) | 0.0004 |
| 13 | P2 | M4 | 1.10 | as specified | 1.100 | D1 | 0.960 (0.002) | 0.996 | 0.949 (0.007) | 0.991 (0.005) | 0.0001 |
| 13 | P2 | M4 | 1.10 | as specified | 1.100 | D2 | 0.935 (0.002) | 0.994 | 0.952 (0.007) | 0.992 (0.005) | 0.0001 |
| 13 | P2 | M4 | 1.10 | as specified | 1.100 | D3 | 0.957 (0.004) | 0.996 | 0.945 (0.007) | 0.985 (0.009) | 0.0001 |
| 13 | P2 | M4 | 1.10 | as specified | 1.100 | D4 | 0.974 (0.004) | 0.997 | 0.947 (0.007) | 0.980 (0.009) | 0.0001 |
| 13 | P2 | M4 | 1.10 | as specified | 1.100 | R1 | 0.975 (0.002) | 0.998 | 0.946 (0.007) | 0.991 (0.005) | 0.0002 |
| 14 | P2 | M5 | 1.10 | as specified | 1.100 | D1 | 0.954 (0.002) | 0.995 | 0.957 (0.006) | 0.980 (0.005) | 0.0007 |
| 14 | P2 | M5 | 1.10 | as specified | 1.100 | D2 | 0.927 (0.002) | 0.993 | 0.954 (0.007) | 0.978 (0.005) | 0.0007 |
| 14 | P2 | M5 | 1.10 | as specified | 1.100 | D3 | 0.915 (0.004) | 0.992 | 0.946 (0.007) | 0.903 (0.009) | 0.0043 |
| 14 | P2 | M5 | 1.10 | as specified | 1.100 | D4 | 0.919 (0.005) | 0.992 | 0.939 (0.008) | 0.881 (0.009) | 0.0053 |
| 14 | P2 | M5 | 1.10 | as specified | 1.100 | R1 | 0.970 (0.002) | 0.997 | 0.953 (0.007) | 0.978 (0.005) | 0.0007 |
| 15 | P2 | M6 | 1.10 | as specified | 1.100 | D1 | 0.959 (0.002) | 0.996 | 0.943 (0.007) | 1.000 (0.005) | 0.0002 |
| 15 | P2 | M6 | 1.10 | as specified | 1.100 | D2 | 0.934 (0.002) | 0.994 | 0.952 (0.007) | 1.004 (0.005) | 0.0001 |
| 15 | P2 | M6 | 1.10 | as specified | 1.100 | D3 | 0.987 (0.005) | 0.999 | 0.955 (0.007) | 1.035 (0.010) | 0.0025 |
| 15 | P2 | M6 | 1.10 | as specified | 1.100 | D4 | 1.008 (0.005) | 1.001 | 0.955 (0.007) | 1.041 (0.010) | 0.0030 |
| 15 | P2 | M6 | 1.10 | as specified | 1.100 | R1 | 0.973 (0.002) | 0.998 | 0.944 (0.007) | 0.998 (0.005) | 0.0003 |
| 16 | P2 | M7 | 1.10 | as specified | 1.100 | D1 | 0.969 (0.002) | 0.997 | 0.950 (0.007) | 1.006 (0.005) | 0.0007 |
| 16 | P2 | M7 | 1.10 | as specified | 1.100 | D2 | 0.944 (0.002) | 0.995 | 0.959 (0.006) | 1.009 (0.005) | 0.0010 |
| 16 | P2 | M7 | 1.10 | as specified | 1.100 | D3 | 0.991 (0.004) | 0.999 | 0.962 (0.006) | 1.034 (0.009) | 0.0032 |
| 16 | P2 | M7 | 1.10 | as specified | 1.100 | D4 | 1.011 (0.005) | 1.001 | 0.959 (0.006) | 1.039 (0.010) | 0.0037 |
| 16 | P2 | M7 | 1.10 | as specified | 1.100 | R1 | 0.982 (0.002) | 0.998 | 0.956 (0.006) | 1.002 (0.005) | 0.0005 |
| 17 | P3 | M0 | 1.10 | as specified | — | D1 | undefined (M0) | 1.000 | 0.942 (0.007) | undefined (M0) | 0.0000 |
| 17 | P3 | M0 | 1.10 | as specified | — | D2 | undefined (M0) | 1.000 | 0.946 (0.007) | undefined (M0) | 0.0000 |
| 17 | P3 | M0 | 1.10 | as specified | — | D3 | undefined (M0) | 1.000 | 0.955 (0.007) | undefined (M0) | 0.0000 |
| 17 | P3 | M0 | 1.10 | as specified | — | D4 | undefined (M0) | 1.000 | 0.956 (0.006) | undefined (M0) | 0.0000 |
| 18 | P3 | M1 | 1.10 | as specified | 1.100 | D1 | 0.989 (0.000) | 0.999 | 0.964 (0.006) | 1.005 (0.000) | 0.0001 |
| 18 | P3 | M1 | 1.10 | as specified | 1.100 | D2 | 0.968 (0.000) | 0.997 | 0.957 (0.006) | 1.015 (0.001) | 0.0004 |
| 18 | P3 | M1 | 1.10 | as specified | 1.100 | D3 | 0.977 (0.001) | 0.998 | 0.969 (0.005) | 0.982 (0.008) | 0.0001 |
| 18 | P3 | M1 | 1.10 | as specified | 1.100 | D4 | 0.977 (0.001) | 0.998 | 0.967 (0.006) | 0.982 (0.008) | 0.0001 |
| 19 | P3 | M2 | 1.10 | as specified | 1.100 | D1 | 0.989 (0.000) | 0.999 | 0.965 (0.006) | 1.006 (0.000) | 0.0001 |
| 19 | P3 | M2 | 1.10 | as specified | 1.100 | D2 | 0.969 (0.000) | 0.997 | 0.960 (0.006) | 1.016 (0.001) | 0.0003 |
| 19 | P3 | M2 | 1.10 | as specified | 1.100 | D3 | 0.982 (0.001) | 0.998 | 0.957 (0.006) | 0.982 (0.009) | 0.0003 |
| 19 | P3 | M2 | 1.10 | as specified | 1.100 | D4 | 0.982 (0.001) | 0.998 | 0.957 (0.006) | 0.983 (0.009) | 0.0003 |
| 20 | P3 | M3 | 1.10 | as specified | 1.100 | D1 | 0.988 (0.000) | 0.999 | 0.970 (0.005) | 1.006 (0.000) | 0.0002 |
| 20 | P3 | M3 | 1.10 | as specified | 1.100 | D2 | 0.968 (0.000) | 0.997 | 0.974 (0.005) | 1.016 (0.001) | 0.0004 |

| Scenario | Population | Mechanism | Target OR | $\gamma$ | Achieved OR | Version | True $\kappa$ (MCSE) | True $\rho$ | Coverage (MCSE) | RE_lin (MCSE) | $\lambda c$ prediction error |
|---|---|---|---|---|---|---|---|---|---|---|---|
| 20 | P3 | M3 | 1.10 | as specified | 1.100 | D3 | 0.933 (0.001) | 0.994 | 0.957 (0.006) | 0.887 (0.007) | 0.0042 |
| 20 | P3 | M3 | 1.10 | as specified | 1.100 | D4 | 0.933 (0.001) | 0.994 | 0.957 (0.006) | 0.886 (0.007) | 0.0042 |
| 21 | P3 | M4 | 1.10 | as specified | 1.100 | D1 | 0.989 (0.000) | 0.999 | 0.969 (0.005) | 1.005 (0.000) | 0.0001 |
| 21 | P3 | M4 | 1.10 | as specified | 1.100 | D2 | 0.968 (0.000) | 0.997 | 0.964 (0.006) | 1.015 (0.001) | 0.0004 |
| 21 | P3 | M4 | 1.10 | as specified | 1.100 | D3 | 0.973 (0.001) | 0.997 | 0.965 (0.006) | 0.984 (0.009) | 0.0005 |
| 21 | P3 | M4 | 1.10 | as specified | 1.100 | D4 | 0.973 (0.001) | 0.997 | 0.966 (0.006) | 0.983 (0.009) | 0.0005 |
| 22 | P3 | M5 | 1.10 | as specified | 1.090* | D1 | 0.988 (0.000) | 0.999 | 0.990 (0.003) | 1.005 (0.000) | 0.0001 |
| 22 | P3 | M5 | 1.10 | as specified | 1.090* | D2 | 0.967 (0.000) | 0.997 | 0.984 (0.004) | 1.014 (0.001) | 0.0004 |
| 22 | P3 | M5 | 1.10 | as specified | 1.090* | D3 | 0.784 (0.001) | 0.982 | 0.992 (0.003) | 0.703 (0.006) | 0.0165 |
| 22 | P3 | M5 | 1.10 | as specified | 1.090* | D4 | 0.783 (0.001) | 0.982 | 0.992 (0.003) | 0.701 (0.006) | 0.0166 |
| 23 | P3 | M6 | 1.10 | as specified | 1.100 | D1 | 0.989 (0.000) | 0.999 | 0.965 (0.006) | 1.006 (0.000) | 0.0001 |
| 23 | P3 | M6 | 1.10 | as specified | 1.100 | D2 | 0.969 (0.000) | 0.997 | 0.962 (0.006) | 1.017 (0.001) | 0.0003 |
| 23 | P3 | M6 | 1.10 | as specified | 1.100 | D3 | 1.010 (0.001) | 1.001 | 0.956 (0.006) | 1.040 (0.009) | 0.0030 |
| 23 | P3 | M6 | 1.10 | as specified | 1.100 | D4 | 1.010 (0.001) | 1.001 | 0.955 (0.007) | 1.040 (0.010) | 0.0030 |
| 24 | P3 | M7 | 1.10 | as specified | 1.065* | D1 | 0.990 (0.000) | 0.999 | 0.989 (0.003) | 1.003 (0.000) | 0.0000 |
| 24 | P3 | M7 | 1.10 | as specified | 1.065* | D2 | 0.972 (0.000) | 0.998 | 0.991 (0.003) | 1.008 (0.001) | 0.0000 |
| 24 | P3 | M7 | 1.10 | as specified | 1.065* | D3 | 0.962 (0.001) | 0.998 | 0.966 (0.006) | 0.955 (0.007) | 0.0010 |
| 24 | P3 | M7 | 1.10 | as specified | 1.065* | D4 | 0.962 (0.001) | 0.998 | 0.966 (0.006) | 0.955 (0.007) | 0.0010 |
| 25 | P3s | M0 | 1.10 | as specified | — | D1 | undefined (M0) | 1.000 | 0.977 (0.005) | undefined (M0) | 0.0000 |
| 25 | P3s | M0 | 1.10 | as specified | — | D2 | undefined (M0) | 1.000 | 0.970 (0.005) | undefined (M0) | 0.0000 |
| 25 | P3s | M0 | 1.10 | as specified | — | D3 | undefined (M0) | 1.000 | 0.956 (0.006) | undefined (M0) | 0.0000 |
| 25 | P3s | M0 | 1.10 | as specified | — | D4 | undefined (M0) | 1.000 | 0.956 (0.006) | undefined (M0) | 0.0000 |
| 26 | P3s | M1 | 1.10 | as specified | 1.100 | D1 | 0.989 (0.000) | 0.999 | 0.936 (0.008) | 1.006 (0.001) | 0.0001 |
| 26 | P3s | M1 | 1.10 | as specified | 1.100 | D2 | 0.968 (0.000) | 0.997 | 0.930 (0.008) | 1.016 (0.002) | 0.0004 |
| 26 | P3s | M1 | 1.10 | as specified | 1.100 | D3 | 0.976 (0.001) | 0.998 | 0.943 (0.007) | 0.972 (0.008) | 0.0002 |
| 26 | P3s | M1 | 1.10 | as specified | 1.100 | D4 | 0.976 (0.001) | 0.998 | 0.940 (0.008) | 0.972 (0.008) | 0.0002 |
| 27 | P3s | M2 | 1.10 | as specified | 1.100 | D1 | 0.989 (0.000) | 0.999 | 0.939 (0.008) | 1.005 (0.001) | 0.0001 |
| 27 | P3s | M2 | 1.10 | as specified | 1.100 | D2 | 0.968 (0.000) | 0.997 | 0.945 (0.007) | 1.014 (0.002) | 0.0003 |
| 27 | P3s | M2 | 1.10 | as specified | 1.100 | D3 | 0.982 (0.001) | 0.998 | 0.953 (0.007) | 0.981 (0.009) | 0.0003 |
| 27 | P3s | M2 | 1.10 | as specified | 1.100 | D4 | 0.982 (0.001) | 0.998 | 0.953 (0.007) | 0.980 (0.009) | 0.0003 |
| 28 | P3s | M3 | 1.10 | as specified | 1.100 | D1 | 0.988 (0.000) | 0.999 | 0.934 (0.008) | 1.008 (0.001) | 0.0002 |
| 28 | P3s | M3 | 1.10 | as specified | 1.100 | D2 | 0.967 (0.000) | 0.997 | 0.931 (0.008) | 1.023 (0.002) | 0.0005 |
| 28 | P3s | M3 | 1.10 | as specified | 1.100 | D3 | 0.934 (0.001) | 0.994 | 0.948 (0.007) | 0.906 (0.008) | 0.0043 |
| 28 | P3s | M3 | 1.10 | as specified | 1.100 | D4 | 0.934 (0.001) | 0.994 | 0.947 (0.007) | 0.905 (0.008) | 0.0043 |
| 29 | P3s | M4 | 1.10 | as specified | 1.100 | D1 | 0.989 (0.000) | 0.999 | 0.937 (0.008) | 1.006 (0.001) | 0.0001 |
| 29 | P3s | M4 | 1.10 | as specified | 1.100 | D2 | 0.968 (0.000) | 0.997 | 0.945 (0.007) | 1.016 (0.002) | 0.0004 |
| 29 | P3s | M4 | 1.10 | as specified | 1.100 | D3 | 0.973 (0.001) | 0.997 | 0.947 (0.007) | 0.983 (0.010) | 0.0005 |
| 29 | P3s | M4 | 1.10 | as specified | 1.100 | D4 | 0.973 (0.001) | 0.997 | 0.948 (0.007) | 0.982 (0.010) | 0.0005 |
| 30 | P3s | M5 | 1.10 | as specified | 1.090* | D1 | 0.988 (0.000) | 0.999 | 0.937 (0.008) | 1.007 (0.001) | 0.0001 |
| 30 | P3s | M5 | 1.10 | as specified | 1.090* | D2 | 0.967 (0.000) | 0.997 | 0.944 (0.007) | 1.021 (0.001) | 0.0004 |
| 30 | P3s | M5 | 1.10 | as specified | 1.090* | D3 | 0.785 (0.001) | 0.982 | 0.958 (0.006) | 0.710 (0.006) | 0.0164 |
| 30 | P3s | M5 | 1.10 | as specified | 1.090* | D4 | 0.784 (0.001) | 0.982 | 0.958 (0.006) | 0.708 (0.007) | 0.0165 |
| 31 | P3s | M6 | 1.10 | as specified | 1.100 | D1 | 0.989 (0.000) | 0.999 | 0.937 (0.008) | 1.004 (0.001) | 0.0001 |
| 31 | P3s | M6 | 1.10 | as specified | 1.100 | D2 | 0.969 (0.000) | 0.997 | 0.928 (0.008) | 1.011 (0.002) | 0.0003 |
| 31 | P3s | M6 | 1.10 | as specified | 1.100 | D3 | 1.010 (0.001) | 1.001 | 0.951 (0.007) | 1.037 (0.010) | 0.0030 |
| 31 | P3s | M6 | 1.10 | as specified | 1.100 | D4 | 1.010 (0.001) | 1.001 | 0.951 (0.007) | 1.037 (0.010) | 0.0030 |
| 32 | P3s | M7 | 1.10 | as specified | 1.065* | D1 | 0.990 (0.000) | 0.999 | 0.931 (0.008) | 1.004 (0.001) | 0.0000 |
| 32 | P3s | M7 | 1.10 | as specified | 1.065* | D2 | 0.972 (0.000) | 0.998 | 0.937 (0.008) | 1.013 (0.001) | 0.0000 |

| Scenario | Population | Mechanism | Target OR | $\gamma$ | Achieved OR | Version | True $\kappa$ (MCSE) | True $\rho$ | Coverage (MCSE) | RE_lin (MCSE) | $\lambda c$ prediction error |
|---|---|---|---|---|---|---|---|---|---|---|---|
| 32 | P3s | M7 | 1.10 | as specified | 1.065* | D3 | 0.962 (0.001) | 0.998 | 0.949 (0.007) | 0.941 (0.009) | 0.0010 |
| 32 | P3s | M7 | 1.10 | as specified | 1.065* | D4 | 0.962 (0.001) | 0.998 | 0.952 (0.007) | 0.940 (0.009) | 0.0010 |
| 33 | P4 | M0 | 1.10 | as specified | — | D1 | undefined (M0) | 1.000 | 0.966 (0.006) | undefined (M0) | 0.0000 |
| 33 | P4 | M0 | 1.10 | as specified | — | D2 | undefined (M0) | 1.000 | 0.965 (0.006) | undefined (M0) | 0.0000 |
| 33 | P4 | M0 | 1.10 | as specified | — | D3 | undefined (M0) | 1.000 | 0.960 (0.006) | undefined (M0) | 0.0001 |
| 33 | P4 | M0 | 1.10 | as specified | — | D4 | undefined (M0) | 1.000 | 0.950 (0.007) | undefined (M0) | 0.0002 |
| 34 | P4 | M1 | 1.10 | as specified | 1.100 | D1 | 0.972 (0.001) | 0.997 | 0.947 (0.007) | 1.001 (0.004) | 0.0001 |
| 34 | P4 | M1 | 1.10 | as specified | 1.100 | D2 | 0.958 (0.001) | 0.996 | 0.946 (0.007) | 1.020 (0.004) | 0.0005 |
| 34 | P4 | M1 | 1.10 | as specified | 1.100 | D3 | 0.961 (0.001) | 0.996 | 0.966 (0.006) | 0.974 (0.007) | 0.0004 |
| 34 | P4 | M1 | 1.10 | as specified | 1.100 | D4 | 0.972 (0.001) | 0.997 | 0.979 (0.005) | 0.963 (0.008) | 0.0006 |
| 35 | P4 | M2 | 1.10 | as specified | 1.100 | D1 | 0.973 (0.001) | 0.997 | 0.954 (0.007) | 1.004 (0.004) | 0.0000 |
| 35 | P4 | M2 | 1.10 | as specified | 1.100 | D2 | 0.959 (0.001) | 0.996 | 0.944 (0.007) | 1.022 (0.004) | 0.0004 |
| 35 | P4 | M2 | 1.10 | as specified | 1.100 | D3 | 0.965 (0.001) | 0.997 | 0.948 (0.007) | 0.970 (0.008) | 0.0007 |
| 35 | P4 | M2 | 1.10 | as specified | 1.100 | D4 | 0.977 (0.001) | 0.998 | 0.944 (0.007) | 0.958 (0.008) | 0.0010 |
| 36 | P4 | M3 | 1.10 | as specified | 1.100 | D1 | 0.967 (0.001) | 0.997 | 0.950 (0.007) | 0.999 (0.003) | 0.0006 |
| 36 | P4 | M3 | 1.10 | as specified | 1.100 | D2 | 0.953 (0.001) | 0.995 | 0.954 (0.007) | 1.019 (0.003) | 0.0010 |
| 36 | P4 | M3 | 1.10 | as specified | 1.100 | D3 | 0.921 (0.001) | 0.992 | 0.958 (0.006) | 0.906 (0.006) | 0.0035 |
| 36 | P4 | M3 | 1.10 | as specified | 1.100 | D4 | 0.925 (0.002) | 0.993 | 0.967 (0.006) | 0.883 (0.006) | 0.0040 |
| 37 | P4 | M4 | 1.10 | as specified | 1.100 | D1 | 0.974 (0.001) | 0.998 | 0.942 (0.007) | 1.012 (0.005) | 0.0001 |
| 37 | P4 | M4 | 1.10 | as specified | 1.100 | D2 | 0.960 (0.001) | 0.996 | 0.945 (0.007) | 1.028 (0.005) | 0.0003 |
| 37 | P4 | M4 | 1.10 | as specified | 1.100 | D3 | 0.968 (0.001) | 0.997 | 0.950 (0.007) | 1.001 (0.010) | 0.0010 |
| 37 | P4 | M4 | 1.10 | as specified | 1.100 | D4 | 0.983 (0.001) | 0.998 | 0.949 (0.007) | 0.997 (0.011) | 0.0016 |
| 38 | P4 | M5 | 1.10 | as specified | 1.100 | D1 | 0.964 (0.001) | 0.997 | 0.958 (0.006) | 0.993 (0.003) | 0.0008 |
| 38 | P4 | M5 | 1.10 | as specified | 1.100 | D2 | 0.950 (0.001) | 0.995 | 0.971 (0.005) | 1.014 (0.003) | 0.0012 |
| 38 | P4 | M5 | 1.10 | as specified | 1.100 | D3 | 0.890 (0.001) | 0.990 | 0.971 (0.005) | 0.886 (0.005) | 0.0064 |
| 38 | P4 | M5 | 1.10 | as specified | 1.100 | D4 | 0.884 (0.002) | 0.989 | 0.968 (0.006) | 0.857 (0.006) | 0.0078 |
| 39 | P4 | M6 | 1.10 | as specified | 1.100 | D1 | 0.973 (0.001) | 0.997 | 0.955 (0.007) | 0.999 (0.005) | 0.0000 |
| 39 | P4 | M6 | 1.10 | as specified | 1.100 | D2 | 0.959 (0.001) | 0.996 | 0.954 (0.007) | 1.015 (0.005) | 0.0004 |
| 39 | P4 | M6 | 1.10 | as specified | 1.100 | D3 | 0.984 (0.001) | 0.998 | 0.955 (0.007) | 1.010 (0.010) | 0.0026 |
| 39 | P4 | M6 | 1.10 | as specified | 1.100 | D4 | 1.001 (0.001) | 1.000 | 0.961 (0.006) | 1.012 (0.010) | 0.0034 |
| 40 | P4 | M7 | 1.10 | as specified | 1.099* | D1 | 0.974 (0.001) | 0.998 | 0.970 (0.005) | 1.008 (0.003) | 0.0001 |
| 40 | P4 | M7 | 1.10 | as specified | 1.099* | D2 | 0.961 (0.001) | 0.996 | 0.967 (0.006) | 1.026 (0.004) | 0.0002 |
| 40 | P4 | M7 | 1.10 | as specified | 1.099* | D3 | 0.967 (0.001) | 0.997 | 0.954 (0.007) | 0.986 (0.007) | 0.0009 |
| 40 | P4 | M7 | 1.10 | as specified | 1.099* | D4 | 0.978 (0.001) | 0.998 | 0.969 (0.005) | 0.972 (0.007) | 0.0011 |
| 41 | P4s | M0 | 1.10 | as specified | — | D1 | undefined (M0) | 1.000 | 0.964 (0.006) | undefined (M0) | 0.0000 |
| 41 | P4s | M0 | 1.10 | as specified | — | D2 | undefined (M0) | 1.000 | 0.975 (0.005) | undefined (M0) | 0.0000 |
| 41 | P4s | M0 | 1.10 | as specified | — | D3 | undefined (M0) | 1.000 | 0.959 (0.006) | undefined (M0) | 0.0000 |
| 41 | P4s | M0 | 1.10 | as specified | — | D4 | undefined (M0) | 1.000 | 0.954 (0.007) | undefined (M0) | 0.0000 |
| 42 | P4s | M1 | 1.10 | as specified | 1.100 | D1 | 0.971 (0.001) | 0.997 | 0.930 (0.008) | 1.000 (0.005) | 0.0002 |
| 42 | P4s | M1 | 1.10 | as specified | 1.100 | D2 | 0.957 (0.001) | 0.996 | 0.930 (0.008) | 1.018 (0.005) | 0.0006 |
| 42 | P4s | M1 | 1.10 | as specified | 1.100 | D3 | 0.960 (0.001) | 0.996 | 0.951 (0.007) | 0.984 (0.008) | 0.0002 |
| 42 | P4s | M1 | 1.10 | as specified | 1.100 | D4 | 0.971 (0.001) | 0.997 | 0.944 (0.007) | 0.975 (0.008) | 0.0004 |
| 43 | P4s | M2 | 1.10 | as specified | 1.100 | D1 | 0.972 (0.001) | 0.997 | 0.942 (0.007) | 0.999 (0.006) | 0.0001 |
| 43 | P4s | M2 | 1.10 | as specified | 1.100 | D2 | 0.958 (0.001) | 0.996 | 0.929 (0.008) | 1.016 (0.006) | 0.0005 |
| 43 | P4s | M2 | 1.10 | as specified | 1.100 | D3 | 0.963 (0.001) | 0.997 | 0.948 (0.007) | 0.964 (0.010) | 0.0006 |
| 43 | P4s | M2 | 1.10 | as specified | 1.100 | D4 | 0.975 (0.001) | 0.998 | 0.959 (0.006) | 0.957 (0.010) | 0.0008 |
| 44 | P4s | M3 | 1.10 | as specified | 1.100 | D1 | 0.967 (0.001) | 0.997 | 0.947 (0.007) | 0.997 (0.004) | 0.0006 |
| 44 | P4s | M3 | 1.10 | as specified | 1.100 | D2 | 0.952 (0.001) | 0.995 | 0.935 (0.008) | 1.019 (0.005) | 0.0010 |

| Scenario | Population | Mechanism | Target OR | $\gamma$ | Achieved OR | Version | True $\kappa$ (MCSE) | True $\rho$ | Coverage (MCSE) | RE_lin (MCSE) | $\lambda c$ prediction error |
|---|---|---|---|---|---|---|---|---|---|---|---|
| 44 | P4s | M3 | 1.10 | as specified | 1.100 | D3 | 0.922 (0.001) | 0.992 | 0.951 (0.007) | 0.912 (0.008) | 0.0034 |
| 44 | P4s | M3 | 1.10 | as specified | 1.100 | D4 | 0.926 (0.002) | 0.993 | 0.958 (0.006) | 0.889 (0.008) | 0.0039 |
| 45 | P4s | M4 | 1.10 | as specified | 1.100 | D1 | 0.974 (0.001) | 0.997 | 0.945 (0.007) | 1.018 (0.005) | 0.0001 |
| 45 | P4s | M4 | 1.10 | as specified | 1.100 | D2 | 0.960 (0.001) | 0.996 | 0.939 (0.008) | 1.036 (0.005) | 0.0003 |
| 45 | P4s | M4 | 1.10 | as specified | 1.100 | D3 | 0.968 (0.001) | 0.997 | 0.945 (0.007) | 1.000 (0.009) | 0.0010 |
| 45 | P4s | M4 | 1.10 | as specified | 1.100 | D4 | 0.982 (0.001) | 0.998 | 0.957 (0.006) | 0.995 (0.010) | 0.0016 |
| 46 | P4s | M5 | 1.10 | as specified | 1.100 | D1 | 0.964 (0.001) | 0.997 | 0.954 (0.007) | 0.992 (0.004) | 0.0009 |
| 46 | P4s | M5 | 1.10 | as specified | 1.100 | D2 | 0.950 (0.001) | 0.995 | 0.935 (0.008) | 1.017 (0.005) | 0.0012 |
| 46 | P4s | M5 | 1.10 | as specified | 1.100 | D3 | 0.887 (0.001) | 0.990 | 0.948 (0.007) | 0.862 (0.007) | 0.0065 |
| 46 | P4s | M5 | 1.10 | as specified | 1.100 | D4 | 0.881 (0.002) | 0.989 | 0.956 (0.006) | 0.827 (0.007) | 0.0079 |
| 47 | P4s | M6 | 1.10 | as specified | 1.100 | D1 | 0.973 (0.001) | 0.997 | 0.959 (0.006) | 1.008 (0.004) | 0.0001 |
| 47 | P4s | M6 | 1.10 | as specified | 1.100 | D2 | 0.959 (0.001) | 0.996 | 0.957 (0.006) | 1.024 (0.004) | 0.0004 |
| 47 | P4s | M6 | 1.10 | as specified | 1.100 | D3 | 0.982 (0.001) | 0.998 | 0.953 (0.007) | 1.009 (0.010) | 0.0024 |
| 47 | P4s | M6 | 1.10 | as specified | 1.100 | D4 | 0.999 (0.001) | 1.000 | 0.956 (0.006) | 1.005 (0.010) | 0.0033 |
| 48 | P4s | M7 | 1.10 | as specified | 1.099* | D1 | 0.973 (0.001) | 0.997 | 0.953 (0.007) | 1.007 (0.004) | 0.0000 |
| 48 | P4s | M7 | 1.10 | as specified | 1.099* | D2 | 0.960 (0.001) | 0.996 | 0.938 (0.008) | 1.030 (0.004) | 0.0003 |
| 48 | P4s | M7 | 1.10 | as specified | 1.099* | D3 | 0.965 (0.001) | 0.997 | 0.973 (0.005) | 0.942 (0.007) | 0.0007 |
| 48 | P4s | M7 | 1.10 | as specified | 1.099* | D4 | 0.976 (0.001) | 0.998 | 0.978 (0.005) | 0.920 (0.008) | 0.0009 |
| 49 | P1 | M1 | 1.25 | as specified | 1.250 | D1 | 0.979 (0.000) | 0.995 | 0.972 (0.005) | 1.039 (0.001) | 0.0012 |
| 49 | P1 | M1 | 1.25 | as specified | 1.250 | D2 | 0.943 (0.001) | 0.988 | 0.979 (0.005) | 1.063 (0.003) | 0.0013 |
| 49 | P1 | M1 | 1.25 | as specified | 1.250 | D3 | 1.009 (0.003) | 1.002 | 0.961 (0.006) | 0.928 (0.014) | 0.0018 |
| 49 | P1 | M1 | 1.25 | as specified | 1.250 | D4 | 1.010 (0.003) | 1.002 | 0.965 (0.006) | 0.929 (0.014) | 0.0018 |
| 50 | P1 | M5 | 1.25 | as specified | 1.149* | D1 | 0.982 (0.000) | 0.997 | 0.963 (0.006) | 1.020 (0.001) | 0.0003 |
| 50 | P1 | M5 | 1.25 | as specified | 1.149* | D2 | 0.947 (0.001) | 0.992 | 0.977 (0.005) | 1.019 (0.002) | 0.0003 |
| 50 | P1 | M5 | 1.25 | as specified | 1.149* | D3 | 0.820 (0.004) | 0.975 | 0.995 (0.002) | 0.754 (0.007) | 0.0253 |
| 50 | P1 | M5 | 1.25 | as specified | 1.149* | D4 | 0.820 (0.004) | 0.975 | 0.995 (0.002) | 0.753 (0.007) | 0.0253 |
| 51 | P2 | M1 | 1.25 | as specified | 1.250 | D1 | 0.957 (0.001) | 0.991 | 0.943 (0.007) | 1.003 (0.006) | 0.0008 |
| 51 | P2 | M1 | 1.25 | as specified | 1.250 | D2 | 0.930 (0.001) | 0.984 | 0.955 (0.007) | 1.015 (0.006) | 0.0009 |
| 51 | P2 | M1 | 1.25 | as specified | 1.250 | D3 | 0.962 (0.002) | 0.992 | 0.945 (0.007) | 0.981 (0.010) | 0.0008 |
| 51 | P2 | M1 | 1.25 | as specified | 1.250 | D4 | 0.978 (0.002) | 0.995 | 0.947 (0.007) | 0.981 (0.010) | 0.0011 |
| 51 | P2 | M1 | 1.25 | as specified | 1.250 | R1 | 0.975 (0.001) | 0.994 | 0.940 (0.008) | 0.994 (0.006) | 0.0005 |
| 52 | P2 | M5 | 1.25 | as specified | 1.250 | D1 | 0.955 (0.001) | 0.990 | 0.962 (0.006) | 0.996 (0.006) | 0.0012 |
| 52 | P2 | M5 | 1.25 | as specified | 1.250 | D2 | 0.926 (0.001) | 0.984 | 0.967 (0.006) | 1.006 (0.006) | 0.0017 |
| 52 | P2 | M5 | 1.25 | as specified | 1.250 | D3 | 0.907 (0.002) | 0.980 | 0.963 (0.006) | 0.892 (0.009) | 0.0112 |
| 52 | P2 | M5 | 1.25 | as specified | 1.250 | D4 | 0.912 (0.002) | 0.981 | 0.959 (0.006) | 0.873 (0.009) | 0.0134 |
| 52 | P2 | M5 | 1.25 | as specified | 1.250 | R1 | 0.974 (0.001) | 0.994 | 0.956 (0.006) | 0.987 (0.006) | 0.0007 |
| 53 | P3 | M1 | 1.25 | as specified | 1.250 | D1 | 0.984 (0.000) | 0.996 | 0.986 (0.004) | 1.016 (0.000) | 0.0013 |
| 53 | P3 | M1 | 1.25 | as specified | 1.250 | D2 | 0.956 (0.000) | 0.990 | 0.982 (0.004) | 1.044 (0.001) | 0.0035 |
| 53 | P3 | M1 | 1.25 | as specified | 1.250 | D3 | 0.982 (0.000) | 0.996 | 0.968 (0.006) | 0.967 (0.010) | 0.0007 |
| 53 | P3 | M1 | 1.25 | as specified | 1.250 | D4 | 0.982 (0.000) | 0.996 | 0.966 (0.006) | 0.967 (0.010) | 0.0008 |
| 54 | P3 | M5 | 1.25 | as specified | 1.090* | D1 | 0.988 (0.000) | 0.999 | 0.990 (0.003) | 1.004 (0.000) | 0.0002 |
| 54 | P3 | M5 | 1.25 | as specified | 1.090* | D2 | 0.967 (0.000) | 0.997 | 0.986 (0.004) | 1.013 (0.001) | 0.0004 |
| 54 | P3 | M5 | 1.25 | as specified | 1.090* | D3 | 0.783 (0.001) | 0.981 | 0.987 (0.004) | 0.695 (0.005) | 0.0167 |
| 54 | P3 | M5 | 1.25 | as specified | 1.090* | D4 | 0.782 (0.001) | 0.981 | 0.987 (0.004) | 0.694 (0.005) | 0.0167 |
| 55 | P3s | M1 | 1.25 | as specified | 1.250 | D1 | 0.984 (0.000) | 0.996 | 0.941 (0.007) | 1.017 (0.001) | 0.0013 |
| 55 | P3s | M1 | 1.25 | as specified | 1.250 | D2 | 0.956 (0.000) | 0.990 | 0.939 (0.008) | 1.042 (0.003) | 0.0036 |
| 55 | P3s | M1 | 1.25 | as specified | 1.250 | D3 | 0.981 (0.000) | 0.996 | 0.951 (0.007) | 0.940 (0.012) | 0.0006 |
| 55 | P3s | M1 | 1.25 | as specified | 1.250 | D4 | 0.981 (0.000) | 0.996 | 0.950 (0.007) | 0.940 (0.013) | 0.0006 |

| Scenario | Population | Mechanism | Target OR | $\gamma$ | Achieved OR | Version | True $\kappa$ (MCSE) | True $\rho$ | Coverage (MCSE) | RE_lin (MCSE) | λc prediction error |
|---|---|---|---|---|---|---|---|---|---|---|---|
| 56 | P3s | M5 | 1.25 | as specified | 1.090* | D1 | 0.988 (0.000) | 0.999 | 0.928 (0.008) | 1.008 (0.001) | 0.0001 |
| 56 | P3s | M5 | 1.25 | as specified | 1.090* | D2 | 0.967 (0.000) | 0.997 | 0.929 (0.008) | 1.023 (0.001) | 0.0004 |
| 56 | P3s | M5 | 1.25 | as specified | 1.090* | D3 | 0.784 (0.001) | 0.982 | 0.946 (0.007) | 0.708 (0.007) | 0.0164 |
| 56 | P3s | M5 | 1.25 | as specified | 1.090* | D4 | 0.783 (0.001) | 0.982 | 0.944 (0.007) | 0.707 (0.007) | 0.0165 |
| 57 | P4 | M1 | 1.25 | as specified | 1.250 | D1 | 0.967 (0.001) | 0.993 | 0.960 (0.006) | 1.014 (0.005) | 0.0015 |
| 57 | P4 | M1 | 1.25 | as specified | 1.250 | D2 | 0.943 (0.001) | 0.987 | 0.960 (0.006) | 1.039 (0.005) | 0.0044 |
| 57 | P4 | M1 | 1.25 | as specified | 1.250 | D3 | 0.968 (0.001) | 0.993 | 0.957 (0.006) | 0.987 (0.009) | 0.0023 |
| 57 | P4 | M1 | 1.25 | as specified | 1.250 | D4 | 0.984 (0.001) | 0.996 | 0.957 (0.006) | 0.973 (0.010) | 0.0039 |
| 58 | P4 | M5 | 1.25 | as specified | 1.250 | D1 | 0.959 (0.001) | 0.991 | 0.967 (0.006) | 1.002 (0.004) | 0.0032 |
| 58 | P4 | M5 | 1.25 | as specified | 1.250 | D2 | 0.935 (0.001) | 0.986 | 0.976 (0.005) | 1.029 (0.004) | 0.0061 |
| 58 | P4 | M5 | 1.25 | as specified | 1.250 | D3 | 0.882 (0.001) | 0.974 | 0.973 (0.005) | 0.860 (0.005) | 0.0164 |
| 58 | P4 | M5 | 1.25 | as specified | 1.250 | D4 | 0.878 (0.001) | 0.973 | 0.974 (0.005) | 0.823 (0.006) | 0.0193 |
| 59 | P4s | M1 | 1.25 | as specified | 1.250 | D1 | 0.967 (0.001) | 0.993 | 0.949 (0.007) | 1.012 (0.005) | 0.0015 |
| 59 | P4s | M1 | 1.25 | as specified | 1.250 | D2 | 0.943 (0.001) | 0.987 | 0.937 (0.008) | 1.038 (0.006) | 0.0045 |
| 59 | P4s | M1 | 1.25 | as specified | 1.250 | D3 | 0.966 (0.001) | 0.992 | 0.960 (0.006) | 0.982 (0.009) | 0.0019 |
| 59 | P4s | M1 | 1.25 | as specified | 1.250 | D4 | 0.982 (0.001) | 0.996 | 0.954 (0.007) | 0.975 (0.010) | 0.0036 |
| 60 | P4s | M5 | 1.25 | as specified | 1.250 | D1 | 0.958 (0.001) | 0.991 | 0.925 (0.008) | 1.004 (0.004) | 0.0033 |
| 60 | P4s | M5 | 1.25 | as specified | 1.250 | D2 | 0.934 (0.001) | 0.985 | 0.921 (0.009) | 1.035 (0.004) | 0.0064 |
| 60 | P4s | M5 | 1.25 | as specified | 1.250 | D3 | 0.884 (0.001) | 0.974 | 0.947 (0.007) | 0.860 (0.006) | 0.0164 |
| 60 | P4s | M5 | 1.25 | as specified | 1.250 | D4 | 0.880 (0.001) | 0.973 | 0.948 (0.007) | 0.819 (0.006) | 0.0193 |
| 61 | P1 | M1 | 1.10 | 0 | 1.100 | D1 | 0.986 (0.000) | 0.999 | 0.977 (0.005) | 1.003 (0.000) | 0.0001 |
| 61 | P1 | M1 | 1.10 | 0 | 1.100 | D2 | 0.951 (0.001) | 0.995 | 0.981 (0.004) | 1.001 (0.001) | 0.0002 |
| 61 | P1 | M1 | 1.10 | 0 | 1.100 | D3 | 0.994 (0.004) | 0.999 | 0.952 (0.007) | 0.957 (0.010) | 0.0006 |
| 61 | P1 | M1 | 1.10 | 0 | 1.100 | D4 | 0.995 (0.004) | 0.999 | 0.950 (0.007) | 0.957 (0.010) | 0.0006 |
| 62 | P1 | M5 | 1.10 | 0 | 1.100 | D1 | 0.985 (0.000) | 0.999 | 0.983 (0.004) | 1.006 (0.001) | 0.0000 |
| 62 | P1 | M5 | 1.10 | 0 | 1.100 | D2 | 0.948 (0.001) | 0.995 | 0.992 (0.003) | 0.998 (0.001) | 0.0001 |
| 62 | P1 | M5 | 1.10 | 0 | 1.100 | D3 | 0.832 (0.005) | 0.984 | 0.986 (0.004) | 0.692 (0.008) | 0.0162 |
| 62 | P1 | M5 | 1.10 | 0 | 1.100 | D4 | 0.832 (0.005) | 0.984 | 0.987 (0.004) | 0.690 (0.008) | 0.0163 |
| 63 | P2 | M1 | 1.10 | 0 | 1.100 | D1 | 0.961 (0.002) | 0.996 | 0.955 (0.007) | 0.997 (0.005) | 0.0000 |
| 63 | P2 | M1 | 1.10 | 0 | 1.100 | D2 | 0.935 (0.002) | 0.994 | 0.964 (0.006) | 0.997 (0.005) | 0.0001 |
| 63 | P2 | M1 | 1.10 | 0 | 1.100 | D3 | 0.960 (0.004) | 0.996 | 0.956 (0.006) | 0.980 (0.009) | 0.0002 |
| 63 | P2 | M1 | 1.10 | 0 | 1.100 | D4 | 0.973 (0.004) | 0.997 | 0.959 (0.006) | 0.978 (0.010) | 0.0001 |
| 63 | P2 | M1 | 1.10 | 0 | 1.100 | R1 | 0.976 (0.002) | 0.998 | 0.951 (0.007) | 0.997 (0.005) | 0.0002 |
| 64 | P2 | M5 | 1.10 | 0 | 1.100 | D1 | 0.956 (0.002) | 0.996 | 0.949 (0.007) | 0.987 (0.005) | 0.0005 |
| 64 | P2 | M5 | 1.10 | 0 | 1.100 | D2 | 0.929 (0.002) | 0.993 | 0.954 (0.007) | 0.985 (0.005) | 0.0004 |
| 64 | P2 | M5 | 1.10 | 0 | 1.100 | D3 | 0.915 (0.005) | 0.992 | 0.956 (0.006) | 0.902 (0.009) | 0.0040 |
| 64 | P2 | M5 | 1.10 | 0 | 1.100 | D4 | 0.920 (0.005) | 0.993 | 0.952 (0.007) | 0.885 (0.009) | 0.0049 |
| 64 | P2 | M5 | 1.10 | 0 | 1.100 | R1 | 0.971 (0.002) | 0.997 | 0.948 (0.007) | 0.987 (0.005) | 0.0005 |

True κ = θ_version / θ_reference (attenuation of the log OR per 10 minutes) and true ρ = exp(θ_version − θ_reference), from 200 stacked outcome draws per scenario; MCSE of κ is the Monte Carlo error of the true value. κ and RE_lin are undefined under M0 (protocol §3.3, §3.5). Coverage: proportion of replicates whose 95% CI (sandwich variance) covered the true ρ. RE_lin: ratio of the expected Wald $\chi^2$ statistics for the association, processed over reference. λc prediction error: absolute difference between exp((λc − 1)·θ_reference) and the true ρ. Achieved OR: the OR per 10 minutes of the full-resolution linear working model after calibration; * the cap on β (the OR of the mechanism's own component at most 3.0) bound, so the target was not reached.

#### Table S4.5d. Proportions of replicates in each decision category (MCSE)

| Scenario | Population | Mechanism | Target OR | γ | Version | v1.1: changed | v1.1: negligible | v1.1: inconclusive | v2.0: equivalent | v2.0: difference within margin | v2.0: difference possibly important | v2.0: inconclusive |
|---|---|---|---|---|---|---|---|---|---|---|---|---|
| 1 | P1 | M0 | 1.10 | as specified | D1 | 0.025 (0.005) | 0.975 (0.005) | 0.000 (0.000) | 0.975 (0.005) | 0.025 (0.005) | 0.000 (0.000) | 0.000 (0.000) |
| 1 | P1 | M0 | 1.10 | as specified | D2 | 0.036 (0.006) | 0.964 (0.006) | 0.000 (0.000) | 0.964 (0.006) | 0.036 (0.006) | 0.000 (0.000) | 0.000 (0.000) |
| 1 | P1 | M0 | 1.10 | as specified | D3 | 0.041 (0.006) | 0.959 (0.006) | 0.000 (0.000) | 0.959 (0.006) | 0.041 (0.006) | 0.000 (0.000) | 0.000 (0.000) |
| 1 | P1 | M0 | 1.10 | as specified | D4 | 0.043 (0.006) | 0.957 (0.006) | 0.000 (0.000) | 0.957 (0.006) | 0.043 (0.006) | 0.000 (0.000) | 0.000 (0.000) |
| 2 | P1 | M1 | 1.10 | as specified | D1 | 0.679 (0.015) | 0.321 (0.015) | 0.000 (0.000) | 0.321 (0.015) | 0.679 (0.015) | 0.000 (0.000) | 0.000 (0.000) |
| 2 | P1 | M1 | 1.10 | as specified | D2 | 0.818 (0.012) | 0.182 (0.012) | 0.000 (0.000) | 0.182 (0.012) | 0.818 (0.012) | 0.000 (0.000) | 0.000 (0.000) |
| 2 | P1 | M1 | 1.10 | as specified | D3 | 0.043 (0.006) | 0.957 (0.006) | 0.000 (0.000) | 0.957 (0.006) | 0.043 (0.006) | 0.000 (0.000) | 0.000 (0.000) |
| 2 | P1 | M1 | 1.10 | as specified | D4 | 0.043 (0.006) | 0.957 (0.006) | 0.000 (0.000) | 0.957 (0.006) | 0.043 (0.006) | 0.000 (0.000) | 0.000 (0.000) |
| 3 | P1 | M2 | 1.10 | as specified | D1 | 0.709 (0.014) | 0.291 (0.014) | 0.000 (0.000) | 0.291 (0.014) | 0.709 (0.014) | 0.000 (0.000) | 0.000 (0.000) |
| 3 | P1 | M2 | 1.10 | as specified | D2 | 0.833 (0.012) | 0.167 (0.012) | 0.000 (0.000) | 0.167 (0.012) | 0.833 (0.012) | 0.000 (0.000) | 0.000 (0.000) |
| 3 | P1 | M2 | 1.10 | as specified | D3 | 0.051 (0.007) | 0.949 (0.007) | 0.000 (0.000) | 0.949 (0.007) | 0.051 (0.007) | 0.000 (0.000) | 0.000 (0.000) |
| 3 | P1 | M2 | 1.10 | as specified | D4 | 0.051 (0.007) | 0.949 (0.007) | 0.000 (0.000) | 0.949 (0.007) | 0.051 (0.007) | 0.000 (0.000) | 0.000 (0.000) |
| 4 | P1 | M3 | 1.10 | as specified | D1 | 0.442 (0.016) | 0.558 (0.016) | 0.000 (0.000) | 0.558 (0.016) | 0.442 (0.016) | 0.000 (0.000) | 0.000 (0.000) |
| 4 | P1 | M3 | 1.10 | as specified | D2 | 0.682 (0.015) | 0.318 (0.015) | 0.000 (0.000) | 0.318 (0.015) | 0.682 (0.015) | 0.000 (0.000) | 0.000 (0.000) |
| 4 | P1 | M3 | 1.10 | as specified | D3 | 0.089 (0.009) | 0.911 (0.009) | 0.000 (0.000) | 0.911 (0.009) | 0.089 (0.009) | 0.000 (0.000) | 0.000 (0.000) |
| 4 | P1 | M3 | 1.10 | as specified | D4 | 0.087 (0.009) | 0.913 (0.009) | 0.000 (0.000) | 0.913 (0.009) | 0.087 (0.009) | 0.000 (0.000) | 0.000 (0.000) |
| 5 | P1 | M4 | 1.10 | as specified | D1 | 0.639 (0.015) | 0.361 (0.015) | 0.000 (0.000) | 0.361 (0.015) | 0.639 (0.015) | 0.000 (0.000) | 0.000 (0.000) |
| 5 | P1 | M4 | 1.10 | as specified | D2 | 0.766 (0.013) | 0.234 (0.013) | 0.000 (0.000) | 0.234 (0.013) | 0.766 (0.013) | 0.000 (0.000) | 0.000 (0.000) |
| 5 | P1 | M4 | 1.10 | as specified | D3 | 0.047 (0.007) | 0.953 (0.007) | 0.000 (0.000) | 0.953 (0.007) | 0.047 (0.007) | 0.000 (0.000) | 0.000 (0.000) |
| 5 | P1 | M4 | 1.10 | as specified | D4 | 0.046 (0.007) | 0.954 (0.007) | 0.000 (0.000) | 0.954 (0.007) | 0.046 (0.007) | 0.000 (0.000) | 0.000 (0.000) |
| 6 | P1 | M5 | 1.10 | as specified | D1 | 0.622 (0.015) | 0.378 (0.015) | 0.000 (0.000) | 0.378 (0.015) | 0.622 (0.015) | 0.000 (0.000) | 0.000 (0.000) |
| 6 | P1 | M5 | 1.10 | as specified | D2 | 0.849 (0.011) | 0.151 (0.011) | 0.000 (0.000) | 0.151 (0.011) | 0.849 (0.011) | 0.000 (0.000) | 0.000 (0.000) |
| 6 | P1 | M5 | 1.10 | as specified | D3 | 0.849 (0.011) | 0.151 (0.011) | 0.000 (0.000) | 0.151 (0.011) | 0.849 (0.011) | 0.000 (0.000) | 0.000 (0.000) |
| 6 | P1 | M5 | 1.10 | as specified | D4 | 0.840 (0.012) | 0.160 (0.012) | 0.000 (0.000) | 0.160 (0.012) | 0.840 (0.012) | 0.000 (0.000) | 0.000 (0.000) |
| 7 | P1 | M6 | 1.10 | as specified | D1 | 0.721 (0.014) | 0.279 (0.014) | 0.000 (0.000) | 0.279 (0.014) | 0.721 (0.014) | 0.000 (0.000) | 0.000 (0.000) |
| 7 | P1 | M6 | 1.10 | as specified | D2 | 0.807 (0.013) | 0.193 (0.013) | 0.000 (0.000) | 0.193 (0.013) | 0.807 (0.013) | 0.000 (0.000) | 0.000 (0.000) |
| 7 | P1 | M6 | 1.10 | as specified | D3 | 0.128 (0.011) | 0.872 (0.011) | 0.000 (0.000) | 0.872 (0.011) | 0.128 (0.011) | 0.000 (0.000) | 0.000 (0.000) |
| 7 | P1 | M6 | 1.10 | as specified | D4 | 0.124 (0.010) | 0.876 (0.010) | 0.000 (0.000) | 0.876 (0.010) | 0.124 (0.010) | 0.000 (0.000) | 0.000 (0.000) |
| 8 | P1 | M7 | 1.10 | as specified | D1 | 0.393 (0.015) | 0.607 (0.015) | 0.000 (0.000) | 0.607 (0.015) | 0.393 (0.015) | 0.000 (0.000) | 0.000 (0.000) |
| 8 | P1 | M7 | 1.10 | as specified | D2 | 0.575 (0.016) | 0.425 (0.016) | 0.000 (0.000) | 0.425 (0.016) | 0.575 (0.016) | 0.000 (0.000) | 0.000 (0.000) |
| 8 | P1 | M7 | 1.10 | as specified | D3 | 0.043 (0.006) | 0.957 (0.006) | 0.000 (0.000) | 0.957 (0.006) | 0.043 (0.006) | 0.000 (0.000) | 0.000 (0.000) |
| 8 | P1 | M7 | 1.10 | as specified | D4 | 0.042 (0.006) | 0.958 (0.006) | 0.000 (0.000) | 0.958 (0.006) | 0.042 (0.006) | 0.000 (0.000) | 0.000 (0.000) |
| 9 | P2 | M0 | 1.10 | as specified | D1 | 0.039 (0.006) | 0.961 (0.006) | 0.000 (0.000) | 0.961 (0.006) | 0.039 (0.006) | 0.000 (0.000) | 0.000 (0.000) |
| 9 | P2 | M0 | 1.10 | as specified | D2 | 0.038 (0.006) | 0.962 (0.006) | 0.000 (0.000) | 0.962 (0.006) | 0.038 (0.006) | 0.000 (0.000) | 0.000 (0.000) |
| 9 | P2 | M0 | 1.10 | as specified | D3 | 0.044 (0.006) | 0.956 (0.006) | 0.000 (0.000) | 0.956 (0.006) | 0.044 (0.006) | 0.000 (0.000) | 0.000 (0.000) |
| 9 | P2 | M0 | 1.10 | as specified | D4 | 0.050 (0.007) | 0.950 (0.007) | 0.000 (0.000) | 0.950 (0.007) | 0.050 (0.007) | 0.000 (0.000) | 0.000 (0.000) |
| 9 | P2 | M0 | 1.10 | as specified | R1 | 0.038 (0.006) | 0.962 (0.006) | 0.000 (0.000) | 0.962 (0.006) | 0.038 (0.006) | 0.000 (0.000) | 0.000 (0.000) |
| 10 | P2 | M1 | 1.10 | as specified | D1 | 0.184 (0.012) | 0.816 (0.012) | 0.000 (0.000) | 0.816 (0.012) | 0.184 (0.012) | 0.000 (0.000) | 0.000 (0.000) |
| 10 | P2 | M1 | 1.10 | as specified | D2 | 0.334 (0.015) | 0.666 (0.015) | 0.000 (0.000) | 0.666 (0.015) | 0.334 (0.015) | 0.000 (0.000) | 0.000 (0.000) |

| Scenario | Population | Mechanism | Target OR | $\gamma$ | Version | v1.1: changed | v1.1: negligible | v1.1: inconclusive | v2.0: equivalent | v2.0: difference within margin | v2.0: difference possibly important | v2.0: inconclusive |
|---|---|---|---|---|---|---|---|---|---|---|---|---|
| 10 | P2 | M1 | 1.10 | as specified | D3 | 0.107 (0.010) | 0.893 (0.010) | 0.000 (0.000) | 0.893 (0.010) | 0.107 (0.010) | 0.000 (0.000) | 0.000 (0.000) |
| 10 | P2 | M1 | 1.10 | as specified | D4 | 0.063 (0.008) | 0.937 (0.008) | 0.000 (0.000) | 0.937 (0.008) | 0.063 (0.008) | 0.000 (0.000) | 0.000 (0.000) |
| 10 | P2 | M1 | 1.10 | as specified | R1 | 0.098 (0.009) | 0.902 (0.009) | 0.000 (0.000) | 0.902 (0.009) | 0.098 (0.009) | 0.000 (0.000) | 0.000 (0.000) |
| 11 | P2 | M2 | 1.10 | as specified | D1 | 0.199 (0.013) | 0.801 (0.013) | 0.000 (0.000) | 0.801 (0.013) | 0.199 (0.013) | 0.000 (0.000) | 0.000 (0.000) |
| 11 | P2 | M2 | 1.10 | as specified | D2 | 0.372 (0.015) | 0.628 (0.015) | 0.000 (0.000) | 0.628 (0.015) | 0.372 (0.015) | 0.000 (0.000) | 0.000 (0.000) |
| 11 | P2 | M2 | 1.10 | as specified | D3 | 0.095 (0.009) | 0.905 (0.009) | 0.000 (0.000) | 0.905 (0.009) | 0.095 (0.009) | 0.000 (0.000) | 0.000 (0.000) |
| 11 | P2 | M2 | 1.10 | as specified | D4 | 0.074 (0.008) | 0.926 (0.008) | 0.000 (0.000) | 0.926 (0.008) | 0.074 (0.008) | 0.000 (0.000) | 0.000 (0.000) |
| 11 | P2 | M2 | 1.10 | as specified | R1 | 0.113 (0.010) | 0.887 (0.010) | 0.000 (0.000) | 0.887 (0.010) | 0.113 (0.010) | 0.000 (0.000) | 0.000 (0.000) |
| 12 | P2 | M3 | 1.10 | as specified | D1 | 0.136 (0.011) | 0.864 (0.011) | 0.000 (0.000) | 0.864 (0.011) | 0.136 (0.011) | 0.000 (0.000) | 0.000 (0.000) |
| 12 | P2 | M3 | 1.10 | as specified | D2 | 0.247 (0.014) | 0.753 (0.014) | 0.000 (0.000) | 0.753 (0.014) | 0.247 (0.014) | 0.000 (0.000) | 0.000 (0.000) |
| 12 | P2 | M3 | 1.10 | as specified | D3 | 0.114 (0.010) | 0.886 (0.010) | 0.000 (0.000) | 0.886 (0.010) | 0.114 (0.010) | 0.000 (0.000) | 0.000 (0.000) |
| 12 | P2 | M3 | 1.10 | as specified | D4 | 0.090 (0.009) | 0.910 (0.009) | 0.000 (0.000) | 0.910 (0.009) | 0.090 (0.009) | 0.000 (0.000) | 0.000 (0.000) |
| 12 | P2 | M3 | 1.10 | as specified | R1 | 0.087 (0.009) | 0.913 (0.009) | 0.000 (0.000) | 0.913 (0.009) | 0.087 (0.009) | 0.000 (0.000) | 0.000 (0.000) |
| 13 | P2 | M4 | 1.10 | as specified | D1 | 0.174 (0.012) | 0.826 (0.012) | 0.000 (0.000) | 0.826 (0.012) | 0.174 (0.012) | 0.000 (0.000) | 0.000 (0.000) |
| 13 | P2 | M4 | 1.10 | as specified | D2 | 0.313 (0.015) | 0.687 (0.015) | 0.000 (0.000) | 0.687 (0.015) | 0.313 (0.015) | 0.000 (0.000) | 0.000 (0.000) |
| 13 | P2 | M4 | 1.10 | as specified | D3 | 0.070 (0.008) | 0.930 (0.008) | 0.000 (0.000) | 0.930 (0.008) | 0.070 (0.008) | 0.000 (0.000) | 0.000 (0.000) |
| 13 | P2 | M4 | 1.10 | as specified | D4 | 0.051 (0.007) | 0.949 (0.007) | 0.000 (0.000) | 0.949 (0.007) | 0.051 (0.007) | 0.000 (0.000) | 0.000 (0.000) |
| 13 | P2 | M4 | 1.10 | as specified | R1 | 0.088 (0.009) | 0.912 (0.009) | 0.000 (0.000) | 0.912 (0.009) | 0.088 (0.009) | 0.000 (0.000) | 0.000 (0.000) |
| 14 | P2 | M5 | 1.10 | as specified | D1 | 0.238 (0.013) | 0.762 (0.013) | 0.000 (0.000) | 0.762 (0.013) | 0.238 (0.013) | 0.000 (0.000) | 0.000 (0.000) |
| 14 | P2 | M5 | 1.10 | as specified | D2 | 0.394 (0.015) | 0.606 (0.015) | 0.000 (0.000) | 0.606 (0.015) | 0.394 (0.015) | 0.000 (0.000) | 0.000 (0.000) |
| 14 | P2 | M5 | 1.10 | as specified | D3 | 0.302 (0.015) | 0.698 (0.015) | 0.000 (0.000) | 0.698 (0.015) | 0.302 (0.015) | 0.000 (0.000) | 0.000 (0.000) |
| 14 | P2 | M5 | 1.10 | as specified | D4 | 0.252 (0.014) | 0.748 (0.014) | 0.000 (0.000) | 0.748 (0.014) | 0.252 (0.014) | 0.000 (0.000) | 0.000 (0.000) |
| 14 | P2 | M5 | 1.10 | as specified | R1 | 0.122 (0.010) | 0.878 (0.010) | 0.000 (0.000) | 0.878 (0.010) | 0.122 (0.010) | 0.000 (0.000) | 0.000 (0.000) |
| 15 | P2 | M6 | 1.10 | as specified | D1 | 0.230 (0.013) | 0.770 (0.013) | 0.000 (0.000) | 0.770 (0.013) | 0.230 (0.013) | 0.000 (0.000) | 0.000 (0.000) |
| 15 | P2 | M6 | 1.10 | as specified | D2 | 0.377 (0.015) | 0.623 (0.015) | 0.000 (0.000) | 0.623 (0.015) | 0.377 (0.015) | 0.000 (0.000) | 0.000 (0.000) |
| 15 | P2 | M6 | 1.10 | as specified | D3 | 0.049 (0.007) | 0.951 (0.007) | 0.000 (0.000) | 0.951 (0.007) | 0.049 (0.007) | 0.000 (0.000) | 0.000 (0.000) |
| 15 | P2 | M6 | 1.10 | as specified | D4 | 0.047 (0.007) | 0.953 (0.007) | 0.000 (0.000) | 0.953 (0.007) | 0.047 (0.007) | 0.000 (0.000) | 0.000 (0.000) |
| 15 | P2 | M6 | 1.10 | as specified | R1 | 0.135 (0.011) | 0.865 (0.011) | 0.000 (0.000) | 0.865 (0.011) | 0.135 (0.011) | 0.000 (0.000) | 0.000 (0.000) |
| 16 | P2 | M7 | 1.10 | as specified | D1 | 0.090 (0.009) | 0.910 (0.009) | 0.000 (0.000) | 0.910 (0.009) | 0.090 (0.009) | 0.000 (0.000) | 0.000 (0.000) |
| 16 | P2 | M7 | 1.10 | as specified | D2 | 0.180 (0.012) | 0.820 (0.012) | 0.000 (0.000) | 0.820 (0.012) | 0.180 (0.012) | 0.000 (0.000) | 0.000 (0.000) |
| 16 | P2 | M7 | 1.10 | as specified | D3 | 0.036 (0.006) | 0.964 (0.006) | 0.000 (0.000) | 0.964 (0.006) | 0.036 (0.006) | 0.000 (0.000) | 0.000 (0.000) |
| 16 | P2 | M7 | 1.10 | as specified | D4 | 0.040 (0.006) | 0.960 (0.006) | 0.000 (0.000) | 0.960 (0.006) | 0.040 (0.006) | 0.000 (0.000) | 0.000 (0.000) |
| 16 | P2 | M7 | 1.10 | as specified | R1 | 0.051 (0.007) | 0.949 (0.007) | 0.000 (0.000) | 0.949 (0.007) | 0.051 (0.007) | 0.000 (0.000) | 0.000 (0.000) |
| 17 | P3 | M0 | 1.10 | as specified | D1 | 0.056 (0.007) | 0.944 (0.007) | 0.000 (0.000) | 0.944 (0.007) | 0.056 (0.007) | 0.000 (0.000) | 0.000 (0.000) |
| 17 | P3 | M0 | 1.10 | as specified | D2 | 0.053 (0.007) | 0.947 (0.007) | 0.000 (0.000) | 0.947 (0.007) | 0.053 (0.007) | 0.000 (0.000) | 0.000 (0.000) |
| 17 | P3 | M0 | 1.10 | as specified | D3 | 0.043 (0.006) | 0.957 (0.006) | 0.000 (0.000) | 0.957 (0.006) | 0.043 (0.006) | 0.000 (0.000) | 0.000 (0.000) |
| 17 | P3 | M0 | 1.10 | as specified | D4 | 0.044 (0.006) | 0.956 (0.006) | 0.000 (0.000) | 0.956 (0.006) | 0.044 (0.006) | 0.000 (0.000) | 0.000 (0.000) |
| 18 | P3 | M1 | 1.10 | as specified | D1 | 1.000 (0.000) | 0.000 (0.000) | 0.000 (0.000) | 0.000 (0.000) | 1.000 (0.000) | 0.000 (0.000) | 0.000 (0.000) |
| 18 | P3 | M1 | 1.10 | as specified | D2 | 1.000 (0.000) | 0.000 (0.000) | 0.000 (0.000) | 0.000 (0.000) | 1.000 (0.000) | 0.000 (0.000) | 0.000 (0.000) |
| 18 | P3 | M1 | 1.10 | as specified | D3 | 0.710 (0.014) | 0.290 (0.014) | 0.000 (0.000) | 0.290 (0.014) | 0.710 (0.014) | 0.000 (0.000) | 0.000 (0.000) |
| 18 | P3 | M1 | 1.10 | as specified | D4 | 0.704 (0.014) | 0.296 (0.014) | 0.000 (0.000) | 0.296 (0.014) | 0.704 (0.014) | 0.000 (0.000) | 0.000 (0.000) |
| 19 | P3 | M2 | 1.10 | as specified | D1 | 1.000 (0.000) | 0.000 (0.000) | 0.000 (0.000) | 0.000 (0.000) | 1.000 (0.000) | 0.000 (0.000) | 0.000 (0.000) |
| 19 | P3 | M2 | 1.10 | as specified | D2 | 1.000 (0.000) | 0.000 (0.000) | 0.000 (0.000) | 0.000 (0.000) | 1.000 (0.000) | 0.000 (0.000) | 0.000 (0.000) |
| 19 | P3 | M2 | 1.10 | as specified | D3 | 0.480 (0.016) | 0.520 (0.016) | 0.000 (0.000) | 0.520 (0.016) | 0.480 (0.016) | 0.000 (0.000) | 0.000 (0.000) |
| 19 | P3 | M2 | 1.10 | as specified | D4 | 0.472 (0.016) | 0.528 (0.016) | 0.000 (0.000) | 0.528 (0.016) | 0.472 (0.016) | 0.000 (0.000) | 0.000 (0.000) |
| 20 | P3 | M3 | 1.10 | as specified | D1 | 1.000 (0.000) | 0.000 (0.000) | 0.000 (0.000) | 0.000 (0.000) | 1.000 (0.000) | 0.000 (0.000) | 0.000 (0.000) |
| 20 | P3 | M3 | 1.10 | as specified | D2 | 1.000 (0.000) | 0.000 (0.000) | 0.000 (0.000) | 0.000 (0.000) | 1.000 (0.000) | 0.000 (0.000) | 0.000 (0.000) |

| Scenario | Population | Mechanism | Target OR | $\gamma$ | Version | v1.1: changed | v1.1: negligible | v1.1: inconclusive | v2.0: equivalent | v2.0: difference within margin | v2.0: difference possibly important | v2.0: inconclusive |
|---|---|---|---|---|---|---|---|---|---|---|---|---|
| 20 | P3 | M3 | 1.10 | as specified | D3 | 1.000 (0.000) | 0.000 (0.000) | 0.000 (0.000) | 0.000 (0.000) | 1.000 (0.000) | 0.000 (0.000) | 0.000 (0.000) |
| 20 | P3 | M3 | 1.10 | as specified | D4 | 1.000 (0.000) | 0.000 (0.000) | 0.000 (0.000) | 0.000 (0.000) | 1.000 (0.000) | 0.000 (0.000) | 0.000 (0.000) |
| 21 | P3 | M4 | 1.10 | as specified | D1 | 1.000 (0.000) | 0.000 (0.000) | 0.000 (0.000) | 0.000 (0.000) | 1.000 (0.000) | 0.000 (0.000) | 0.000 (0.000) |
| 21 | P3 | M4 | 1.10 | as specified | D2 | 1.000 (0.000) | 0.000 (0.000) | 0.000 (0.000) | 0.000 (0.000) | 1.000 (0.000) | 0.000 (0.000) | 0.000 (0.000) |
| 21 | P3 | M4 | 1.10 | as specified | D3 | 0.813 (0.012) | 0.187 (0.012) | 0.000 (0.000) | 0.187 (0.012) | 0.813 (0.012) | 0.000 (0.000) | 0.000 (0.000) |
| 21 | P3 | M4 | 1.10 | as specified | D4 | 0.805 (0.013) | 0.195 (0.013) | 0.000 (0.000) | 0.195 (0.013) | 0.805 (0.013) | 0.000 (0.000) | 0.000 (0.000) |
| 22 | P3 | M5 | 1.10 | as specified | D1 | 1.000 (0.000) | 0.000 (0.000) | 0.000 (0.000) | 0.000 (0.000) | 1.000 (0.000) | 0.000 (0.000) | 0.000 (0.000) |
| 22 | P3 | M5 | 1.10 | as specified | D2 | 1.000 (0.000) | 0.000 (0.000) | 0.000 (0.000) | 0.000 (0.000) | 1.000 (0.000) | 0.000 (0.000) | 0.000 (0.000) |
| 22 | P3 | M5 | 1.10 | as specified | D3 | 1.000 (0.000) | 0.000 (0.000) | 0.000 (0.000) | 0.000 (0.000) | 1.000 (0.000) | 0.000 (0.000) | 0.000 (0.000) |
| 22 | P3 | M5 | 1.10 | as specified | D4 | 1.000 (0.000) | 0.000 (0.000) | 0.000 (0.000) | 0.000 (0.000) | 1.000 (0.000) | 0.000 (0.000) | 0.000 (0.000) |
| 23 | P3 | M6 | 1.10 | as specified | D1 | 1.000 (0.000) | 0.000 (0.000) | 0.000 (0.000) | 0.000 (0.000) | 1.000 (0.000) | 0.000 (0.000) | 0.000 (0.000) |
| 23 | P3 | M6 | 1.10 | as specified | D2 | 1.000 (0.000) | 0.000 (0.000) | 0.000 (0.000) | 0.000 (0.000) | 1.000 (0.000) | 0.000 (0.000) | 0.000 (0.000) |
| 23 | P3 | M6 | 1.10 | as specified | D3 | 0.163 (0.012) | 0.837 (0.012) | 0.000 (0.000) | 0.837 (0.012) | 0.163 (0.012) | 0.000 (0.000) | 0.000 (0.000) |
| 23 | P3 | M6 | 1.10 | as specified | D4 | 0.172 (0.012) | 0.828 (0.012) | 0.000 (0.000) | 0.828 (0.012) | 0.172 (0.012) | 0.000 (0.000) | 0.000 (0.000) |
| 24 | P3 | M7 | 1.10 | as specified | D1 | 1.000 (0.000) | 0.000 (0.000) | 0.000 (0.000) | 0.000 (0.000) | 1.000 (0.000) | 0.000 (0.000) | 0.000 (0.000) |
| 24 | P3 | M7 | 1.10 | as specified | D2 | 1.000 (0.000) | 0.000 (0.000) | 0.000 (0.000) | 0.000 (0.000) | 1.000 (0.000) | 0.000 (0.000) | 0.000 (0.000) |
| 24 | P3 | M7 | 1.10 | as specified | D3 | 0.877 (0.010) | 0.123 (0.010) | 0.000 (0.000) | 0.123 (0.010) | 0.877 (0.010) | 0.000 (0.000) | 0.000 (0.000) |
| 24 | P3 | M7 | 1.10 | as specified | D4 | 0.872 (0.011) | 0.128 (0.011) | 0.000 (0.000) | 0.128 (0.011) | 0.872 (0.011) | 0.000 (0.000) | 0.000 (0.000) |
| 25 | P3s | M0 | 1.10 | as specified | D1 | 0.023 (0.005) | 0.977 (0.005) | 0.000 (0.000) | 0.977 (0.005) | 0.023 (0.005) | 0.000 (0.000) | 0.000 (0.000) |
| 25 | P3s | M0 | 1.10 | as specified | D2 | 0.029 (0.005) | 0.971 (0.005) | 0.000 (0.000) | 0.971 (0.005) | 0.029 (0.005) | 0.000 (0.000) | 0.000 (0.000) |
| 25 | P3s | M0 | 1.10 | as specified | D3 | 0.044 (0.006) | 0.956 (0.006) | 0.000 (0.000) | 0.956 (0.006) | 0.044 (0.006) | 0.000 (0.000) | 0.000 (0.000) |
| 25 | P3s | M0 | 1.10 | as specified | D4 | 0.044 (0.006) | 0.956 (0.006) | 0.000 (0.000) | 0.956 (0.006) | 0.044 (0.006) | 0.000 (0.000) | 0.000 (0.000) |
| 26 | P3s | M1 | 1.10 | as specified | D1 | 0.962 (0.006) | 0.038 (0.006) | 0.000 (0.000) | 0.038 (0.006) | 0.962 (0.006) | 0.000 (0.000) | 0.000 (0.000) |
| 26 | P3s | M1 | 1.10 | as specified | D2 | 0.978 (0.005) | 0.022 (0.005) | 0.000 (0.000) | 0.022 (0.005) | 0.978 (0.005) | 0.000 (0.000) | 0.000 (0.000) |
| 26 | P3s | M1 | 1.10 | as specified | D3 | 0.114 (0.010) | 0.886 (0.010) | 0.000 (0.000) | 0.886 (0.010) | 0.114 (0.010) | 0.000 (0.000) | 0.000 (0.000) |
| 26 | P3s | M1 | 1.10 | as specified | D4 | 0.111 (0.010) | 0.889 (0.010) | 0.000 (0.000) | 0.889 (0.010) | 0.111 (0.010) | 0.000 (0.000) | 0.000 (0.000) |
| 27 | P3s | M2 | 1.10 | as specified | D1 | 0.961 (0.006) | 0.039 (0.006) | 0.000 (0.000) | 0.039 (0.006) | 0.961 (0.006) | 0.000 (0.000) | 0.000 (0.000) |
| 27 | P3s | M2 | 1.10 | as specified | D2 | 0.985 (0.004) | 0.015 (0.004) | 0.000 (0.000) | 0.015 (0.004) | 0.985 (0.004) | 0.000 (0.000) | 0.000 (0.000) |
| 27 | P3s | M2 | 1.10 | as specified | D3 | 0.088 (0.009) | 0.912 (0.009) | 0.000 (0.000) | 0.912 (0.009) | 0.088 (0.009) | 0.000 (0.000) | 0.000 (0.000) |
| 27 | P3s | M2 | 1.10 | as specified | D4 | 0.088 (0.009) | 0.912 (0.009) | 0.000 (0.000) | 0.912 (0.009) | 0.088 (0.009) | 0.000 (0.000) | 0.000 (0.000) |
| 28 | P3s | M3 | 1.10 | as specified | D1 | 0.882 (0.010) | 0.118 (0.010) | 0.000 (0.000) | 0.118 (0.010) | 0.882 (0.010) | 0.000 (0.000) | 0.000 (0.000) |
| 28 | P3s | M3 | 1.10 | as specified | D2 | 0.917 (0.009) | 0.083 (0.009) | 0.000 (0.000) | 0.083 (0.009) | 0.917 (0.009) | 0.000 (0.000) | 0.000 (0.000) |
| 28 | P3s | M3 | 1.10 | as specified | D3 | 0.490 (0.016) | 0.510 (0.016) | 0.000 (0.000) | 0.510 (0.016) | 0.490 (0.016) | 0.000 (0.000) | 0.000 (0.000) |
| 28 | P3s | M3 | 1.10 | as specified | D4 | 0.490 (0.016) | 0.510 (0.016) | 0.000 (0.000) | 0.510 (0.016) | 0.490 (0.016) | 0.000 (0.000) | 0.000 (0.000) |
| 29 | P3s | M4 | 1.10 | as specified | D1 | 0.968 (0.006) | 0.032 (0.006) | 0.000 (0.000) | 0.032 (0.006) | 0.968 (0.006) | 0.000 (0.000) | 0.000 (0.000) |
| 29 | P3s | M4 | 1.10 | as specified | D2 | 0.988 (0.003) | 0.012 (0.003) | 0.000 (0.000) | 0.012 (0.003) | 0.988 (0.003) | 0.000 (0.000) | 0.000 (0.000) |
| 29 | P3s | M4 | 1.10 | as specified | D3 | 0.128 (0.011) | 0.872 (0.011) | 0.000 (0.000) | 0.872 (0.011) | 0.128 (0.011) | 0.000 (0.000) | 0.000 (0.000) |
| 29 | P3s | M4 | 1.10 | as specified | D4 | 0.129 (0.011) | 0.871 (0.011) | 0.000 (0.000) | 0.871 (0.011) | 0.129 (0.011) | 0.000 (0.000) | 0.000 (0.000) |
| 30 | P3s | M5 | 1.10 | as specified | D1 | 0.717 (0.014) | 0.283 (0.014) | 0.000 (0.000) | 0.283 (0.014) | 0.717 (0.014) | 0.000 (0.000) | 0.000 (0.000) |
| 30 | P3s | M5 | 1.10 | as specified | D2 | 0.779 (0.013) | 0.221 (0.013) | 0.000 (0.000) | 0.221 (0.013) | 0.779 (0.013) | 0.000 (0.000) | 0.000 (0.000) |
| 30 | P3s | M5 | 1.10 | as specified | D3 | 1.000 (0.000) | 0.000 (0.000) | 0.000 (0.000) | 0.000 (0.000) | 1.000 (0.000) | 0.000 (0.000) | 0.000 (0.000) |
| 30 | P3s | M5 | 1.10 | as specified | D4 | 1.000 (0.000) | 0.000 (0.000) | 0.000 (0.000) | 0.000 (0.000) | 1.000 (0.000) | 0.000 (0.000) | 0.000 (0.000) |
| 31 | P3s | M6 | 1.10 | as specified | D1 | 0.981 (0.004) | 0.019 (0.004) | 0.000 (0.000) | 0.019 (0.004) | 0.981 (0.004) | 0.000 (0.000) | 0.000 (0.000) |
| 31 | P3s | M6 | 1.10 | as specified | D2 | 0.993 (0.003) | 0.007 (0.003) | 0.000 (0.000) | 0.007 (0.003) | 0.993 (0.003) | 0.000 (0.000) | 0.000 (0.000) |
| 31 | P3s | M6 | 1.10 | as specified | D3 | 0.052 (0.007) | 0.948 (0.007) | 0.000 (0.000) | 0.948 (0.007) | 0.052 (0.007) | 0.000 (0.000) | 0.000 (0.000) |
| 31 | P3s | M6 | 1.10 | as specified | D4 | 0.049 (0.007) | 0.951 (0.007) | 0.000 (0.000) | 0.951 (0.007) | 0.049 (0.007) | 0.000 (0.000) | 0.000 (0.000) |
| 32 | P3s | M7 | 1.10 | as specified | D1 | 0.592 (0.016) | 0.408 (0.016) | 0.000 (0.000) | 0.408 (0.016) | 0.592 (0.016) | 0.000 (0.000) | 0.000 (0.000) |

| Scenario | Population | Mechanism | Target OR | $\gamma$ | Version | v1.1: changed | v1.1: negligible | v1.1: inconclusive | v2.0: equivalent | v2.0: difference within margin | v2.0: difference possibly important | v2.0: inconclusive |
|---|---|---|---|---|---|---|---|---|---|---|---|---|
| 32 | P3s | M7 | 1.10 | as specified | D2 | 0.669 (0.015) | 0.331 (0.015) | 0.000 (0.000) | 0.331 (0.015) | 0.669 (0.015) | 0.000 (0.000) | 0.000 (0.000) |
| 32 | P3s | M7 | 1.10 | as specified | D3 | 0.141 (0.011) | 0.859 (0.011) | 0.000 (0.000) | 0.859 (0.011) | 0.141 (0.011) | 0.000 (0.000) | 0.000 (0.000) |
| 32 | P3s | M7 | 1.10 | as specified | D4 | 0.138 (0.011) | 0.862 (0.011) | 0.000 (0.000) | 0.862 (0.011) | 0.138 (0.011) | 0.000 (0.000) | 0.000 (0.000) |
| 33 | P4 | M0 | 1.10 | as specified | D1 | 0.033 (0.006) | 0.967 (0.006) | 0.000 (0.000) | 0.967 (0.006) | 0.033 (0.006) | 0.000 (0.000) | 0.000 (0.000) |
| 33 | P4 | M0 | 1.10 | as specified | D2 | 0.033 (0.006) | 0.967 (0.006) | 0.000 (0.000) | 0.967 (0.006) | 0.033 (0.006) | 0.000 (0.000) | 0.000 (0.000) |
| 33 | P4 | M0 | 1.10 | as specified | D3 | 0.040 (0.006) | 0.960 (0.006) | 0.000 (0.000) | 0.960 (0.006) | 0.040 (0.006) | 0.000 (0.000) | 0.000 (0.000) |
| 33 | P4 | M0 | 1.10 | as specified | D4 | 0.043 (0.006) | 0.957 (0.006) | 0.000 (0.000) | 0.957 (0.006) | 0.043 (0.006) | 0.000 (0.000) | 0.000 (0.000) |
| 34 | P4 | M1 | 1.10 | as specified | D1 | 0.839 (0.012) | 0.161 (0.012) | 0.000 (0.000) | 0.161 (0.012) | 0.839 (0.012) | 0.000 (0.000) | 0.000 (0.000) |
| 34 | P4 | M1 | 1.10 | as specified | D2 | 0.975 (0.005) | 0.025 (0.005) | 0.000 (0.000) | 0.025 (0.005) | 0.975 (0.005) | 0.000 (0.000) | 0.000 (0.000) |
| 34 | P4 | M1 | 1.10 | as specified | D3 | 0.584 (0.016) | 0.416 (0.016) | 0.000 (0.000) | 0.416 (0.016) | 0.584 (0.016) | 0.000 (0.000) | 0.000 (0.000) |
| 34 | P4 | M1 | 1.10 | as specified | D4 | 0.283 (0.014) | 0.717 (0.014) | 0.000 (0.000) | 0.717 (0.014) | 0.283 (0.014) | 0.000 (0.000) | 0.000 (0.000) |
| 35 | P4 | M2 | 1.10 | as specified | D1 | 0.780 (0.013) | 0.220 (0.013) | 0.000 (0.000) | 0.220 (0.013) | 0.780 (0.013) | 0.000 (0.000) | 0.000 (0.000) |
| 35 | P4 | M2 | 1.10 | as specified | D2 | 0.976 (0.005) | 0.024 (0.005) | 0.000 (0.000) | 0.024 (0.005) | 0.976 (0.005) | 0.000 (0.000) | 0.000 (0.000) |
| 35 | P4 | M2 | 1.10 | as specified | D3 | 0.446 (0.016) | 0.554 (0.016) | 0.000 (0.000) | 0.554 (0.016) | 0.446 (0.016) | 0.000 (0.000) | 0.000 (0.000) |
| 35 | P4 | M2 | 1.10 | as specified | D4 | 0.198 (0.013) | 0.802 (0.013) | 0.000 (0.000) | 0.802 (0.013) | 0.198 (0.013) | 0.000 (0.000) | 0.000 (0.000) |
| 36 | P4 | M3 | 1.10 | as specified | D1 | 0.918 (0.009) | 0.082 (0.009) | 0.000 (0.000) | 0.082 (0.009) | 0.918 (0.009) | 0.000 (0.000) | 0.000 (0.000) |
| 36 | P4 | M3 | 1.10 | as specified | D2 | 0.987 (0.004) | 0.013 (0.004) | 0.000 (0.000) | 0.013 (0.004) | 0.987 (0.004) | 0.000 (0.000) | 0.000 (0.000) |
| 36 | P4 | M3 | 1.10 | as specified | D3 | 0.985 (0.004) | 0.015 (0.004) | 0.000 (0.000) | 0.015 (0.004) | 0.985 (0.004) | 0.000 (0.000) | 0.000 (0.000) |
| 36 | P4 | M3 | 1.10 | as specified | D4 | 0.948 (0.007) | 0.052 (0.007) | 0.000 (0.000) | 0.052 (0.007) | 0.948 (0.007) | 0.000 (0.000) | 0.000 (0.000) |
| 37 | P4 | M4 | 1.10 | as specified | D1 | 0.775 (0.013) | 0.225 (0.013) | 0.000 (0.000) | 0.225 (0.013) | 0.775 (0.013) | 0.000 (0.000) | 0.000 (0.000) |
| 37 | P4 | M4 | 1.10 | as specified | D2 | 0.970 (0.005) | 0.030 (0.005) | 0.000 (0.000) | 0.030 (0.005) | 0.970 (0.005) | 0.000 (0.000) | 0.000 (0.000) |
| 37 | P4 | M4 | 1.10 | as specified | D3 | 0.387 (0.015) | 0.613 (0.015) | 0.000 (0.000) | 0.613 (0.015) | 0.387 (0.015) | 0.000 (0.000) | 0.000 (0.000) |
| 37 | P4 | M4 | 1.10 | as specified | D4 | 0.126 (0.010) | 0.874 (0.010) | 0.000 (0.000) | 0.874 (0.010) | 0.126 (0.010) | 0.000 (0.000) | 0.000 (0.000) |
| 38 | P4 | M5 | 1.10 | as specified | D1 | 0.921 (0.009) | 0.079 (0.009) | 0.000 (0.000) | 0.079 (0.009) | 0.921 (0.009) | 0.000 (0.000) | 0.000 (0.000) |
| 38 | P4 | M5 | 1.10 | as specified | D2 | 0.988 (0.003) | 0.012 (0.003) | 0.000 (0.000) | 0.012 (0.003) | 0.988 (0.003) | 0.000 (0.000) | 0.000 (0.000) |
| 38 | P4 | M5 | 1.10 | as specified | D3 | 1.000 (0.000) | 0.000 (0.000) | 0.000 (0.000) | 0.000 (0.000) | 1.000 (0.000) | 0.000 (0.000) | 0.000 (0.000) |
| 38 | P4 | M5 | 1.10 | as specified | D4 | 0.999 (0.001) | 0.001 (0.001) | 0.000 (0.000) | 0.001 (0.001) | 0.999 (0.001) | 0.000 (0.000) | 0.000 (0.000) |
| 39 | P4 | M6 | 1.10 | as specified | D1 | 0.811 (0.012) | 0.189 (0.012) | 0.000 (0.000) | 0.189 (0.012) | 0.811 (0.012) | 0.000 (0.000) | 0.000 (0.000) |
| 39 | P4 | M6 | 1.10 | as specified | D2 | 0.983 (0.004) | 0.017 (0.004) | 0.000 (0.000) | 0.017 (0.004) | 0.983 (0.004) | 0.000 (0.000) | 0.000 (0.000) |
| 39 | P4 | M6 | 1.10 | as specified | D3 | 0.119 (0.010) | 0.881 (0.010) | 0.000 (0.000) | 0.881 (0.010) | 0.119 (0.010) | 0.000 (0.000) | 0.000 (0.000) |
| 39 | P4 | M6 | 1.10 | as specified | D4 | 0.044 (0.006) | 0.956 (0.006) | 0.000 (0.000) | 0.956 (0.006) | 0.044 (0.006) | 0.000 (0.000) | 0.000 (0.000) |
| 40 | P4 | M7 | 1.10 | as specified | D1 | 0.758 (0.014) | 0.242 (0.014) | 0.000 (0.000) | 0.242 (0.014) | 0.758 (0.014) | 0.000 (0.000) | 0.000 (0.000) |
| 40 | P4 | M7 | 1.10 | as specified | D2 | 0.955 (0.007) | 0.045 (0.007) | 0.000 (0.000) | 0.045 (0.007) | 0.955 (0.007) | 0.000 (0.000) | 0.000 (0.000) |
| 40 | P4 | M7 | 1.10 | as specified | D3 | 0.430 (0.016) | 0.570 (0.016) | 0.000 (0.000) | 0.570 (0.016) | 0.430 (0.016) | 0.000 (0.000) | 0.000 (0.000) |
| 40 | P4 | M7 | 1.10 | as specified | D4 | 0.177 (0.012) | 0.823 (0.012) | 0.000 (0.000) | 0.823 (0.012) | 0.177 (0.012) | 0.000 (0.000) | 0.000 (0.000) |
| 41 | P4s | M0 | 1.10 | as specified | D1 | 0.035 (0.006) | 0.965 (0.006) | 0.000 (0.000) | 0.965 (0.006) | 0.035 (0.006) | 0.000 (0.000) | 0.000 (0.000) |
| 41 | P4s | M0 | 1.10 | as specified | D2 | 0.025 (0.005) | 0.975 (0.005) | 0.000 (0.000) | 0.975 (0.005) | 0.025 (0.005) | 0.000 (0.000) | 0.000 (0.000) |
| 41 | P4s | M0 | 1.10 | as specified | D3 | 0.041 (0.006) | 0.959 (0.006) | 0.000 (0.000) | 0.959 (0.006) | 0.041 (0.006) | 0.000 (0.000) | 0.000 (0.000) |
| 41 | P4s | M0 | 1.10 | as specified | D4 | 0.046 (0.007) | 0.954 (0.007) | 0.000 (0.000) | 0.954 (0.007) | 0.046 (0.007) | 0.000 (0.000) | 0.000 (0.000) |
| 42 | P4s | M1 | 1.10 | as specified | D1 | 0.197 (0.013) | 0.803 (0.013) | 0.000 (0.000) | 0.803 (0.013) | 0.197 (0.013) | 0.000 (0.000) | 0.000 (0.000) |
| 42 | P4s | M1 | 1.10 | as specified | D2 | 0.313 (0.015) | 0.687 (0.015) | 0.000 (0.000) | 0.687 (0.015) | 0.313 (0.015) | 0.000 (0.000) | 0.000 (0.000) |
| 42 | P4s | M1 | 1.10 | as specified | D3 | 0.145 (0.011) | 0.855 (0.011) | 0.000 (0.000) | 0.855 (0.011) | 0.145 (0.011) | 0.000 (0.000) | 0.000 (0.000) |
| 42 | P4s | M1 | 1.10 | as specified | D4 | 0.083 (0.009) | 0.917 (0.009) | 0.000 (0.000) | 0.917 (0.009) | 0.083 (0.009) | 0.000 (0.000) | 0.000 (0.000) |
| 43 | P4s | M2 | 1.10 | as specified | D1 | 0.195 (0.013) | 0.805 (0.013) | 0.000 (0.000) | 0.805 (0.013) | 0.195 (0.013) | 0.000 (0.000) | 0.000 (0.000) |
| 43 | P4s | M2 | 1.10 | as specified | D2 | 0.323 (0.015) | 0.677 (0.015) | 0.000 (0.000) | 0.677 (0.015) | 0.323 (0.015) | 0.000 (0.000) | 0.000 (0.000) |
| 43 | P4s | M2 | 1.10 | as specified | D3 | 0.126 (0.011) | 0.874 (0.011) | 0.000 (0.000) | 0.874 (0.011) | 0.126 (0.011) | 0.000 (0.000) | 0.000 (0.000) |
| 43 | P4s | M2 | 1.10 | as specified | D4 | 0.077 (0.008) | 0.923 (0.008) | 0.000 (0.000) | 0.923 (0.008) | 0.077 (0.008) | 0.000 (0.000) | 0.000 (0.000) |

| Scenario | Population | Mechanism | Target OR | γ | Version | v1.1: changed | v1.1: negligible | v1.1: inconclusive | v2.0: equivalent | v2.0: difference within margin | v2.0: difference possibly important | v2.0: inconclusive |
|---|---|---|---|---|---|---|---|---|---|---|---|---|
| 44 | P4s | M3 | 1.10 | as specified | D1 | 0.219 (0.013) | 0.781 (0.013) | 0.000 (0.000) | 0.781 (0.013) | 0.219 (0.013) | 0.000 (0.000) | 0.000 (0.000) |
| 44 | P4s | M3 | 1.10 | as specified | D2 | 0.281 (0.014) | 0.719 (0.014) | 0.000 (0.000) | 0.719 (0.014) | 0.281 (0.014) | 0.000 (0.000) | 0.000 (0.000) |
| 44 | P4s | M3 | 1.10 | as specified | D3 | 0.403 (0.016) | 0.597 (0.016) | 0.000 (0.000) | 0.597 (0.016) | 0.403 (0.016) | 0.000 (0.000) | 0.000 (0.000) |
| 44 | P4s | M3 | 1.10 | as specified | D4 | 0.337 (0.015) | 0.663 (0.015) | 0.000 (0.000) | 0.663 (0.015) | 0.337 (0.015) | 0.000 (0.000) | 0.000 (0.000) |
| 45 | P4s | M4 | 1.10 | as specified | D1 | 0.205 (0.013) | 0.795 (0.013) | 0.000 (0.000) | 0.795 (0.013) | 0.205 (0.013) | 0.000 (0.000) | 0.000 (0.000) |
| 45 | P4s | M4 | 1.10 | as specified | D2 | 0.358 (0.015) | 0.642 (0.015) | 0.000 (0.000) | 0.642 (0.015) | 0.358 (0.015) | 0.000 (0.000) | 0.000 (0.000) |
| 45 | P4s | M4 | 1.10 | as specified | D3 | 0.102 (0.010) | 0.898 (0.010) | 0.000 (0.000) | 0.898 (0.010) | 0.102 (0.010) | 0.000 (0.000) | 0.000 (0.000) |
| 45 | P4s | M4 | 1.10 | as specified | D4 | 0.055 (0.007) | 0.945 (0.007) | 0.000 (0.000) | 0.945 (0.007) | 0.055 (0.007) | 0.000 (0.000) | 0.000 (0.000) |
| 46 | P4s | M5 | 1.10 | as specified | D1 | 0.194 (0.013) | 0.806 (0.013) | 0.000 (0.000) | 0.806 (0.013) | 0.194 (0.013) | 0.000 (0.000) | 0.000 (0.000) |
| 46 | P4s | M5 | 1.10 | as specified | D2 | 0.224 (0.013) | 0.776 (0.013) | 0.000 (0.000) | 0.776 (0.013) | 0.224 (0.013) | 0.000 (0.000) | 0.000 (0.000) |
| 46 | P4s | M5 | 1.10 | as specified | D3 | 0.719 (0.014) | 0.281 (0.014) | 0.000 (0.000) | 0.281 (0.014) | 0.719 (0.014) | 0.000 (0.000) | 0.000 (0.000) |
| 46 | P4s | M5 | 1.10 | as specified | D4 | 0.735 (0.014) | 0.265 (0.014) | 0.000 (0.000) | 0.265 (0.014) | 0.735 (0.014) | 0.000 (0.000) | 0.000 (0.000) |
| 47 | P4s | M6 | 1.10 | as specified | D1 | 0.211 (0.013) | 0.789 (0.013) | 0.000 (0.000) | 0.789 (0.013) | 0.211 (0.013) | 0.000 (0.000) | 0.000 (0.000) |
| 47 | P4s | M6 | 1.10 | as specified | D2 | 0.366 (0.015) | 0.634 (0.015) | 0.000 (0.000) | 0.634 (0.015) | 0.366 (0.015) | 0.000 (0.000) | 0.000 (0.000) |
| 47 | P4s | M6 | 1.10 | as specified | D3 | 0.056 (0.007) | 0.944 (0.007) | 0.000 (0.000) | 0.944 (0.007) | 0.056 (0.007) | 0.000 (0.000) | 0.000 (0.000) |
| 47 | P4s | M6 | 1.10 | as specified | D4 | 0.045 (0.007) | 0.955 (0.007) | 0.000 (0.000) | 0.955 (0.007) | 0.045 (0.007) | 0.000 (0.000) | 0.000 (0.000) |
| 48 | P4s | M7 | 1.10 | as specified | D1 | 0.127 (0.011) | 0.873 (0.011) | 0.000 (0.000) | 0.873 (0.011) | 0.127 (0.011) | 0.000 (0.000) | 0.000 (0.000) |
| 48 | P4s | M7 | 1.10 | as specified | D2 | 0.201 (0.013) | 0.799 (0.013) | 0.000 (0.000) | 0.799 (0.013) | 0.201 (0.013) | 0.000 (0.000) | 0.000 (0.000) |
| 48 | P4s | M7 | 1.10 | as specified | D3 | 0.090 (0.009) | 0.910 (0.009) | 0.000 (0.000) | 0.910 (0.009) | 0.090 (0.009) | 0.000 (0.000) | 0.000 (0.000) |
| 48 | P4s | M7 | 1.10 | as specified | D4 | 0.053 (0.007) | 0.947 (0.007) | 0.000 (0.000) | 0.947 (0.007) | 0.053 (0.007) | 0.000 (0.000) | 0.000 (0.000) |
| 49 | P1 | M1 | 1.25 | as specified | D1 | 0.982 (0.004) | 0.018 (0.004) | 0.000 (0.000) | 0.018 (0.004) | 0.982 (0.004) | 0.000 (0.000) | 0.000 (0.000) |
| 49 | P1 | M1 | 1.25 | as specified | D2 | 1.000 (0.000) | 0.000 (0.000) | 0.000 (0.000) | 0.000 (0.000) | 1.000 (0.000) | 0.000 (0.000) | 0.000 (0.000) |
| 49 | P1 | M1 | 1.25 | as specified | D3 | 0.037 (0.006) | 0.952 (0.007) | 0.011 (0.003) | 0.952 (0.007) | 0.031 (0.005) | 0.006 (0.002) | 0.011 (0.003) |
| 49 | P1 | M1 | 1.25 | as specified | D4 | 0.037 (0.006) | 0.951 (0.007) | 0.012 (0.003) | 0.951 (0.007) | 0.031 (0.005) | 0.006 (0.002) | 0.012 (0.003) |
| 50 | P1 | M5 | 1.25 | as specified | D1 | 0.718 (0.014) | 0.282 (0.014) | 0.000 (0.000) | 0.282 (0.014) | 0.718 (0.014) | 0.000 (0.000) | 0.000 (0.000) |
| 50 | P1 | M5 | 1.25 | as specified | D2 | 0.982 (0.004) | 0.018 (0.004) | 0.000 (0.000) | 0.018 (0.004) | 0.982 (0.004) | 0.000 (0.000) | 0.000 (0.000) |
| 50 | P1 | M5 | 1.25 | as specified | D3 | 0.984 (0.004) | 0.015 (0.004) | 0.001 (0.001) | 0.015 (0.004) | 0.883 (0.010) | 0.101 (0.010) | 0.001 (0.001) |
| 50 | P1 | M5 | 1.25 | as specified | D4 | 0.981 (0.004) | 0.018 (0.004) | 0.001 (0.001) | 0.018 (0.004) | 0.878 (0.010) | 0.103 (0.010) | 0.001 (0.001) |
| 51 | P2 | M1 | 1.25 | as specified | D1 | 0.596 (0.016) | 0.404 (0.016) | 0.000 (0.000) | 0.404 (0.016) | 0.596 (0.016) | 0.000 (0.000) | 0.000 (0.000) |
| 51 | P2 | M1 | 1.25 | as specified | D2 | 0.878 (0.010) | 0.122 (0.010) | 0.000 (0.000) | 0.122 (0.010) | 0.878 (0.010) | 0.000 (0.000) | 0.000 (0.000) |
| 51 | P2 | M1 | 1.25 | as specified | D3 | 0.244 (0.014) | 0.756 (0.014) | 0.000 (0.000) | 0.756 (0.014) | 0.243 (0.014) | 0.001 (0.001) | 0.000 (0.000) |
| 51 | P2 | M1 | 1.25 | as specified | D4 | 0.115 (0.010) | 0.885 (0.010) | 0.000 (0.000) | 0.885 (0.010) | 0.115 (0.010) | 0.000 (0.000) | 0.000 (0.000) |
| 51 | P2 | M1 | 1.25 | as specified | R1 | 0.262 (0.014) | 0.738 (0.014) | 0.000 (0.000) | 0.738 (0.014) | 0.262 (0.014) | 0.000 (0.000) | 0.000 (0.000) |
| 52 | P2 | M5 | 1.25 | as specified | D1 | 0.708 (0.014) | 0.292 (0.014) | 0.000 (0.000) | 0.292 (0.014) | 0.708 (0.014) | 0.000 (0.000) | 0.000 (0.000) |
| 52 | P2 | M5 | 1.25 | as specified | D2 | 0.948 (0.007) | 0.052 (0.007) | 0.000 (0.000) | 0.052 (0.007) | 0.948 (0.007) | 0.000 (0.000) | 0.000 (0.000) |
| 52 | P2 | M5 | 1.25 | as specified | D3 | 0.823 (0.012) | 0.177 (0.012) | 0.000 (0.000) | 0.177 (0.012) | 0.802 (0.013) | 0.021 (0.005) | 0.000 (0.000) |
| 52 | P2 | M5 | 1.25 | as specified | D4 | 0.759 (0.014) | 0.241 (0.014) | 0.000 (0.000) | 0.241 (0.014) | 0.728 (0.014) | 0.031 (0.005) | 0.000 (0.000) |
| 52 | P2 | M5 | 1.25 | as specified | R1 | 0.312 (0.015) | 0.688 (0.015) | 0.000 (0.000) | 0.688 (0.015) | 0.312 (0.015) | 0.000 (0.000) | 0.000 (0.000) |
| 53 | P3 | M1 | 1.25 | as specified | D1 | 1.000 (0.000) | 0.000 (0.000) | 0.000 (0.000) | 0.000 (0.000) | 1.000 (0.000) | 0.000 (0.000) | 0.000 (0.000) |
| 53 | P3 | M1 | 1.25 | as specified | D2 | 1.000 (0.000) | 0.000 (0.000) | 0.000 (0.000) | 0.000 (0.000) | 1.000 (0.000) | 0.000 (0.000) | 0.000 (0.000) |
| 53 | P3 | M1 | 1.25 | as specified | D3 | 0.803 (0.013) | 0.197 (0.013) | 0.000 (0.000) | 0.197 (0.013) | 0.803 (0.013) | 0.000 (0.000) | 0.000 (0.000) |
| 53 | P3 | M1 | 1.25 | as specified | D4 | 0.796 (0.013) | 0.204 (0.013) | 0.000 (0.000) | 0.204 (0.013) | 0.796 (0.013) | 0.000 (0.000) | 0.000 (0.000) |
| 54 | P3 | M5 | 1.25 | as specified | D1 | 1.000 (0.000) | 0.000 (0.000) | 0.000 (0.000) | 0.000 (0.000) | 1.000 (0.000) | 0.000 (0.000) | 0.000 (0.000) |
| 54 | P3 | M5 | 1.25 | as specified | D2 | 1.000 (0.000) | 0.000 (0.000) | 0.000 (0.000) | 0.000 (0.000) | 1.000 (0.000) | 0.000 (0.000) | 0.000 (0.000) |
| 54 | P3 | M5 | 1.25 | as specified | D3 | 1.000 (0.000) | 0.000 (0.000) | 0.000 (0.000) | 0.000 (0.000) | 1.000 (0.000) | 0.000 (0.000) | 0.000 (0.000) |
| 54 | P3 | M5 | 1.25 | as specified | D4 | 1.000 (0.000) | 0.000 (0.000) | 0.000 (0.000) | 0.000 (0.000) | 1.000 (0.000) | 0.000 (0.000) | 0.000 (0.000) |
| 55 | P3s | M1 | 1.25 | as specified | D1 | 1.000 (0.000) | 0.000 (0.000) | 0.000 (0.000) | 0.000 (0.000) | 1.000 (0.000) | 0.000 (0.000) | 0.000 (0.000) |

| Scenario | Population | Mechanism | Target OR | γ | Version | v1.1: changed | v1.1: negligible | v1.1: inconclusive | v2.0: equivalent | v2.0: difference within margin | v2.0: difference possibly important | v2.0: inconclusive |
|---|---|---|---|---|---|---|---|---|---|---|---|---|
| 55 | P3s | M1 | 1.25 | as specified | D2 | 1.000 (0.000) | 0.000 (0.000) | 0.000 (0.000) | 0.000 (0.000) | 1.000 (0.000) | 0.000 (0.000) | 0.000 (0.000) |
| 55 | P3s | M1 | 1.25 | as specified | D3 | 0.124 (0.010) | 0.876 (0.010) | 0.000 (0.000) | 0.876 (0.010) | 0.124 (0.010) | 0.000 (0.000) | 0.000 (0.000) |
| 55 | P3s | M1 | 1.25 | as specified | D4 | 0.119 (0.010) | 0.881 (0.010) | 0.000 (0.000) | 0.881 (0.010) | 0.119 (0.010) | 0.000 (0.000) | 0.000 (0.000) |
| 56 | P3s | M5 | 1.25 | as specified | D1 | 0.727 (0.014) | 0.273 (0.014) | 0.000 (0.000) | 0.273 (0.014) | 0.727 (0.014) | 0.000 (0.000) | 0.000 (0.000) |
| 56 | P3s | M5 | 1.25 | as specified | D2 | 0.777 (0.013) | 0.223 (0.013) | 0.000 (0.000) | 0.223 (0.013) | 0.777 (0.013) | 0.000 (0.000) | 0.000 (0.000) |
| 56 | P3s | M5 | 1.25 | as specified | D3 | 1.000 (0.000) | 0.000 (0.000) | 0.000 (0.000) | 0.000 (0.000) | 1.000 (0.000) | 0.000 (0.000) | 0.000 (0.000) |
| 56 | P3s | M5 | 1.25 | as specified | D4 | 1.000 (0.000) | 0.000 (0.000) | 0.000 (0.000) | 0.000 (0.000) | 1.000 (0.000) | 0.000 (0.000) | 0.000 (0.000) |
| 57 | P4 | M1 | 1.25 | as specified | D1 | 0.996 (0.002) | 0.004 (0.002) | 0.000 (0.000) | 0.004 (0.002) | 0.996 (0.002) | 0.000 (0.000) | 0.000 (0.000) |
| 57 | P4 | M1 | 1.25 | as specified | D2 | 1.000 (0.000) | 0.000 (0.000) | 0.000 (0.000) | 0.000 (0.000) | 1.000 (0.000) | 0.000 (0.000) | 0.000 (0.000) |
| 57 | P4 | M1 | 1.25 | as specified | D3 | 0.661 (0.015) | 0.339 (0.015) | 0.000 (0.000) | 0.339 (0.015) | 0.661 (0.015) | 0.000 (0.000) | 0.000 (0.000) |
| 57 | P4 | M1 | 1.25 | as specified | D4 | 0.216 (0.013) | 0.784 (0.013) | 0.000 (0.000) | 0.784 (0.013) | 0.216 (0.013) | 0.000 (0.000) | 0.000 (0.000) |
| 58 | P4 | M5 | 1.25 | as specified | D1 | 1.000 (0.000) | 0.000 (0.000) | 0.000 (0.000) | 0.000 (0.000) | 1.000 (0.000) | 0.000 (0.000) | 0.000 (0.000) |
| 58 | P4 | M5 | 1.25 | as specified | D2 | 1.000 (0.000) | 0.000 (0.000) | 0.000 (0.000) | 0.000 (0.000) | 1.000 (0.000) | 0.000 (0.000) | 0.000 (0.000) |
| 58 | P4 | M5 | 1.25 | as specified | D3 | 1.000 (0.000) | 0.000 (0.000) | 0.000 (0.000) | 0.000 (0.000) | 1.000 (0.000) | 0.000 (0.000) | 0.000 (0.000) |
| 58 | P4 | M5 | 1.25 | as specified | D4 | 1.000 (0.000) | 0.000 (0.000) | 0.000 (0.000) | 0.000 (0.000) | 1.000 (0.000) | 0.000 (0.000) | 0.000 (0.000) |
| 59 | P4s | M1 | 1.25 | as specified | D1 | 0.537 (0.016) | 0.463 (0.016) | 0.000 (0.000) | 0.463 (0.016) | 0.537 (0.016) | 0.000 (0.000) | 0.000 (0.000) |
| 59 | P4s | M1 | 1.25 | as specified | D2 | 0.878 (0.010) | 0.122 (0.010) | 0.000 (0.000) | 0.122 (0.010) | 0.878 (0.010) | 0.000 (0.000) | 0.000 (0.000) |
| 59 | P4s | M1 | 1.25 | as specified | D3 | 0.195 (0.013) | 0.805 (0.013) | 0.000 (0.000) | 0.805 (0.013) | 0.195 (0.013) | 0.000 (0.000) | 0.000 (0.000) |
| 59 | P4s | M1 | 1.25 | as specified | D4 | 0.069 (0.008) | 0.931 (0.008) | 0.000 (0.000) | 0.931 (0.008) | 0.069 (0.008) | 0.000 (0.000) | 0.000 (0.000) |
| 60 | P4s | M5 | 1.25 | as specified | D1 | 0.489 (0.016) | 0.511 (0.016) | 0.000 (0.000) | 0.511 (0.016) | 0.489 (0.016) | 0.000 (0.000) | 0.000 (0.000) |
| 60 | P4s | M5 | 1.25 | as specified | D2 | 0.601 (0.015) | 0.397 (0.015) | 0.002 (0.001) | 0.397 (0.015) | 0.579 (0.016) | 0.022 (0.005) | 0.002 (0.001) |
| 60 | P4s | M5 | 1.25 | as specified | D3 | 0.959 (0.006) | 0.039 (0.006) | 0.002 (0.001) | 0.039 (0.006) | 0.790 (0.013) | 0.169 (0.012) | 0.002 (0.001) |
| 60 | P4s | M5 | 1.25 | as specified | D4 | 0.933 (0.008) | 0.064 (0.008) | 0.003 (0.002) | 0.064 (0.008) | 0.759 (0.014) | 0.174 (0.012) | 0.003 (0.002) |
| 61 | P1 | M1 | 1.10 | 0 | D1 | 0.730 (0.014) | 0.270 (0.014) | 0.000 (0.000) | 0.270 (0.014) | 0.730 (0.014) | 0.000 (0.000) | 0.000 (0.000) |
| 61 | P1 | M1 | 1.10 | 0 | D2 | 0.825 (0.012) | 0.175 (0.012) | 0.000 (0.000) | 0.175 (0.012) | 0.825 (0.012) | 0.000 (0.000) | 0.000 (0.000) |
| 61 | P1 | M1 | 1.10 | 0 | D3 | 0.047 (0.007) | 0.953 (0.007) | 0.000 (0.000) | 0.953 (0.007) | 0.047 (0.007) | 0.000 (0.000) | 0.000 (0.000) |
| 61 | P1 | M1 | 1.10 | 0 | D4 | 0.049 (0.007) | 0.951 (0.007) | 0.000 (0.000) | 0.951 (0.007) | 0.049 (0.007) | 0.000 (0.000) | 0.000 (0.000) |
| 62 | P1 | M5 | 1.10 | 0 | D1 | 0.735 (0.014) | 0.265 (0.014) | 0.000 (0.000) | 0.265 (0.014) | 0.735 (0.014) | 0.000 (0.000) | 0.000 (0.000) |
| 62 | P1 | M5 | 1.10 | 0 | D2 | 0.892 (0.010) | 0.108 (0.010) | 0.000 (0.000) | 0.108 (0.010) | 0.892 (0.010) | 0.000 (0.000) | 0.000 (0.000) |
| 62 | P1 | M5 | 1.10 | 0 | D3 | 0.875 (0.010) | 0.125 (0.010) | 0.000 (0.000) | 0.125 (0.010) | 0.875 (0.010) | 0.000 (0.000) | 0.000 (0.000) |
| 62 | P1 | M5 | 1.10 | 0 | D4 | 0.872 (0.011) | 0.128 (0.011) | 0.000 (0.000) | 0.128 (0.011) | 0.872 (0.011) | 0.000 (0.000) | 0.000 (0.000) |
| 63 | P2 | M1 | 1.10 | 0 | D1 | 0.207 (0.013) | 0.793 (0.013) | 0.000 (0.000) | 0.793 (0.013) | 0.207 (0.013) | 0.000 (0.000) | 0.000 (0.000) |
| 63 | P2 | M1 | 1.10 | 0 | D2 | 0.340 (0.015) | 0.660 (0.015) | 0.000 (0.000) | 0.660 (0.015) | 0.340 (0.015) | 0.000 (0.000) | 0.000 (0.000) |
| 63 | P2 | M1 | 1.10 | 0 | D3 | 0.097 (0.009) | 0.903 (0.009) | 0.000 (0.000) | 0.903 (0.009) | 0.097 (0.009) | 0.000 (0.000) | 0.000 (0.000) |
| 63 | P2 | M1 | 1.10 | 0 | D4 | 0.067 (0.008) | 0.933 (0.008) | 0.000 (0.000) | 0.933 (0.008) | 0.067 (0.008) | 0.000 (0.000) | 0.000 (0.000) |
| 63 | P2 | M1 | 1.10 | 0 | R1 | 0.102 (0.010) | 0.898 (0.010) | 0.000 (0.000) | 0.898 (0.010) | 0.102 (0.010) | 0.000 (0.000) | 0.000 (0.000) |
| 64 | P2 | M5 | 1.10 | 0 | D1 | 0.212 (0.013) | 0.788 (0.013) | 0.000 (0.000) | 0.788 (0.013) | 0.212 (0.013) | 0.000 (0.000) | 0.000 (0.000) |
| 64 | P2 | M5 | 1.10 | 0 | D2 | 0.375 (0.015) | 0.625 (0.015) | 0.000 (0.000) | 0.625 (0.015) | 0.375 (0.015) | 0.000 (0.000) | 0.000 (0.000) |
| 64 | P2 | M5 | 1.10 | 0 | D3 | 0.262 (0.014) | 0.738 (0.014) | 0.000 (0.000) | 0.738 (0.014) | 0.262 (0.014) | 0.000 (0.000) | 0.000 (0.000) |
| 64 | P2 | M5 | 1.10 | 0 | D4 | 0.214 (0.013) | 0.786 (0.013) | 0.000 (0.000) | 0.786 (0.013) | 0.214 (0.013) | 0.000 (0.000) | 0.000 (0.000) |
| 64 | P2 | M5 | 1.10 | 0 | R1 | 0.128 (0.011) | 0.872 (0.011) | 0.000 (0.000) | 0.872 (0.011) | 0.128 (0.011) | 0.000 (0.000) | 0.000 (0.000) |

Version 1.1 rule: changed (CI excludes 1); negligible (CI includes 1 and lies within 0.95–1.05); otherwise inconclusive. Version 2.0 rule (§2.4): CI excludes 1 or not × CI within 0.95–1.05 or not.

#### Table S4.5e. Bootstrap validation of the sandwich CIs (protocol §3.4)

| Scenario | Version | Replicates | Sandwich CI coverage (MCSE) | Bootstrap CI coverage (MCSE) | Mean sandwich SE | Mean bootstrap SE |
|---|---|---|---|---|---|---|
| 2 | D1 | 100 | 0.970 (0.017) | 0.950 (0.022) | 0.0007 | 0.0009 |
| 2 | D2 | 100 | 0.980 (0.014) | 0.960 (0.020) | 0.0020 | 0.0023 |
| 2 | D3 | 100 | 0.990 (0.010) | 0.990 (0.010) | 0.0058 | 0.0065 |
| 2 | D4 | 100 | 0.990 (0.010) | 0.990 (0.010) | 0.0058 | 0.0065 |
| 6 | D1 | 100 | 0.990 (0.010) | 0.970 (0.017) | 0.0008 | 0.0010 |
| 6 | D2 | 100 | 0.990 (0.010) | 0.970 (0.017) | 0.0021 | 0.0025 |
| 6 | D3 | 100 | 0.970 (0.017) | 0.970 (0.017) | 0.0063 | 0.0070 |
| 6 | D4 | 100 | 0.970 (0.017) | 0.970 (0.017) | 0.0063 | 0.0071 |

Scenarios 2 (P1, M1) and 6 (P1, M5); 100 replicates each, 500 paired bootstrap resamples per replicate.

#### Table S4.5f. Model failures by method and version (all scenarios combined)

| Method | Version | Replicates | Failures | Version 1.1 rule | Stability check only | Run error (3 retries) |
|---|---|---|---|---|---|---|
| Linear (Module A procedure) | D1 | 64,000 | 26 | 5 | 0 | 21 |
| Linear (Module A procedure) | D2 | 64,000 | 26 | 5 | 0 | 21 |
| Linear (Module A procedure) | D3 | 64,000 | 26 | 5 | 0 | 21 |
| Linear (Module A procedure) | D4 | 64,000 | 26 | 5 | 0 | 21 |
| ≥15-minute model | D1 | 64,000 | 26 | 5 | 0 | 21 |
| ≥15-minute model | D2 | 64,000 | 26 | 5 | 0 | 21 |
| ≥15-minute model | D3 | 64,000 | 26 | 5 | 0 | 21 |
| ≥15-minute model | D4 | 64,000 | 26 | 5 | 0 | 21 |
| Spline contrasts (Module E procedure) | D1 | 64,000 | 27 | 5 | 0 | 22 |
| Spline contrasts (Module E procedure) | D2 | 64,000 | 27 | 5 | 0 | 22 |
| Spline contrasts (Module E procedure) | D3 | 64,000 | 27 | 5 | 0 | 22 |
| Spline contrasts (Module E procedure) | D4 | 64,000 | 28 | 6 | 0 | 22 |
| Linear (Module A procedure) | R1 | 12,000 | 0 | 0 | 0 | 0 |
| ≥15-minute model | R1 | 12,000 | 0 | 0 | 0 | 0 |
| Spline contrasts (Module E procedure) | R1 | 12,000 | 0 | 0 | 0 | 0 |

Failure columns: version 1.1 failure rule; stability check only (refit from the estimates with a stricter tolerance changed an exposure coefficient by more than 1e-6); run errors after 3 retries within the replicate.

#### Table S4.5g. Cross-scenario summaries

| Measure | Scenario × version rows | Replicates | Proportion (MCSE) |
|---|---|---|---|
| False reassurance, ratio scale (true ρ outside 0.95–1.05; version 1.1 rule) | 0 | 0 | not estimable (no rows) |
| False reassurance, 60 vs 15 minutes (true ratio outside 0.95–1.05) | 73 | 72,966 | 0.001 (0.000) |
| False reassurance, attenuation scale (true κ outside 0.90–1.10; M0 rows excluded, reported value) | 22 | 21,992 | 0.057 (0.002) |
| False reassurance, attenuation scale, frozen-code value (includes 3 M0 rows) | 25 | 24,992 | 0.165 (0.002) |
| False alarm (true ρ within 0.99–1.01; declared changed) | 237 | 236,910 | 0.420 (0.001) |

Pooled over scenario × version rows meeting each condition. κ and RE_lin are undefined under M0 (protocol §3.3); the frozen aggregation code included 3 M0 rows in the attenuation-scale summary, and the value excluding them is reported (Supplementary File 2). Complete results for the ≥15-minute model and the spline contrasts (all reference points and comparison points) are in the CSV files released with the code.

#### Table S4.5h. Module E: all estimands

#### Table S4.5i. E1: ratio of spline-based ORs, processed version / reference (c versus 15 minutes)

| Cohort | Version | c (minutes) | Ratio of ORs, c vs 15 minutes (95% CI) | CI excludes 1 | Primary margin (0.95–1.05) | Sensitivity margin (0.90–1.11) |
|---|---|---|---|---|---|---|
| MOVER | D1 | 30 | 0.996 (0.973–1.020) | no | no difference detected; practically equivalent | no difference detected; practically equivalent |
| MOVER | D1 | 60 | 0.993 (0.960–1.025) | no | no difference detected; practically equivalent | no difference detected; practically equivalent |
| MOVER | D2 | 30 | 1.009 (0.970–1.051) | no | inconclusive | no difference detected; practically equivalent |
| MOVER | D2 | 60 | 1.004 (0.948–1.061) | no | inconclusive | no difference detected; practically equivalent |
| MOVER | D3 | 30 | 1.046 (0.932–1.177) | no | inconclusive | inconclusive |
| MOVER | D3 | 60 | 1.050 (0.877–1.250) | no | inconclusive | inconclusive |
| MOVER | D4 | 30 | 1.043 (0.929–1.172) | no | inconclusive | inconclusive |
| MOVER | D4 | 60 | 1.047 (0.874–1.246) | no | inconclusive | inconclusive |
| VitalDB | D1 | 30 | 1.020 (0.993–1.049) | no | no difference detected; practically equivalent | no difference detected; practically equivalent |
| VitalDB | D1 | 60 | 1.005 (0.968–1.042) | no | no difference detected; practically equivalent | no difference detected; practically equivalent |
| VitalDB | D2 | 30 | 1.021 (0.987–1.058) | no | inconclusive | no difference detected; practically equivalent |
| VitalDB | D2 | 60 | 0.997 (0.949–1.041) | no | inconclusive | no difference detected; practically equivalent |
| VitalDB | D3 | 30 | 1.026 (0.978–1.082) | no | inconclusive | no difference detected; practically equivalent |
| VitalDB | D3 | 60 | 0.979 (0.903–1.061) | no | inconclusive | no difference detected; practically equivalent |
| VitalDB | D4 | 30 | 1.026 (0.976–1.086) | no | inconclusive | no difference detected; practically equivalent |
| VitalDB | D4 | 60 | 0.985 (0.898–1.077) | no | inconclusive | inconclusive |
| VitalDB | R1 | 30 | 1.021 (0.996–1.048) | no | no difference detected; practically equivalent | no difference detected; practically equivalent |
| VitalDB | R1 | 60 | 1.010 (0.974–1.043) | no | no difference detected; practically equivalent | no difference detected; practically equivalent |

Averaged over phases; 95% CIs from 2,000 paired bootstrap resamples (seed 20261009); knots at the R0 locations (1.00, 15.00 and 73.90 minutes) in every version. Primary contrast: D3, 60 versus 15 minutes. The support rule (at least 20 patients in each cohort at the comparison point) was met for c = 30 and c = 60. Bootstrap failures: 1 of 2,000 in MOVER (stability check only) and 0 in VitalDB.

#### Table S4.5j. E2: standardized risk difference between c and 15 minutes (percentage points)

| Cohort | Version | c (minutes) | Risk difference, version | Risk difference, reference | Version − reference | Classification (±1 percentage point) |
|---|---|---|---|---|---|---|
| MOVER | D1 | 30 | 0.37 (−3.93 to 5.16) | 0.43 (−4.14 to 5.51) | −0.06 (−0.45 to 0.31) | no difference detected; practically equivalent |
| MOVER | D1 | 60 | 3.92 (−2.80 to 11.66) | 4.04 (−3.10 to 12.27) | −0.12 (−0.71 to 0.40) | no difference detected; practically equivalent |
| MOVER | D2 | 30 | 0.58 (−3.47 to 5.11) | 0.43 (−4.14 to 5.51) | 0.16 (−0.49 to 0.77) | no difference detected; practically equivalent |
| MOVER | D2 | 60 | 4.12 (−2.26 to 11.46) | 4.04 (−3.10 to 12.27) | 0.08 (−0.89 to 0.96) | no difference detected; practically equivalent |
| MOVER | D3 | 30 | 1.21 (−2.85 to 5.80) | 0.43 (−4.14 to 5.51) | 0.78 (−1.10 to 2.64) | inconclusive |
| MOVER | D3 | 60 | 5.00 (−1.44 to 12.55) | 4.04 (−3.10 to 12.27) | 0.95 (−2.11 to 3.71) | inconclusive |
| MOVER | D4 | 30 | 1.17 (−2.88 to 5.79) | 0.43 (−4.14 to 5.51) | 0.74 (−1.16 to 2.59) | inconclusive |
| MOVER | D4 | 60 | 4.93 (−1.52 to 12.40) | 4.04 (−3.10 to 12.27) | 0.89 (−2.21 to 3.67) | inconclusive |
| VitalDB | D1 | 30 | 1.75 (−1.55 to 5.62) | 1.36 (−2.12 to 5.38) | 0.39 (−0.13 to 0.89) | no difference detected; practically equivalent |
| VitalDB | D1 | 60 | 4.89 (−1.96 to 13.15) | 4.76 (−2.39 to 13.29) | 0.14 (−0.65 to 0.79) | no difference detected; practically equivalent |
| VitalDB | D2 | 30 | 1.77 (−1.36 to 5.43) | 1.36 (−2.12 to 5.38) | 0.41 (−0.24 to 1.00) | inconclusive |
| VitalDB | D2 | 60 | 4.72 (−2.02 to 12.61) | 4.76 (−2.39 to 13.29) | −0.03 (−1.06 to 0.75) | inconclusive |

| Cohort | Version | c (minutes) | Risk difference, version | Risk difference, reference | Version − reference | Classification (±1 percentage point) |
|---|---|---|---|---|---|---|
| VitalDB | D3 | 30 | 1.88 (−1.30 to 5.55) | 1.36 (−2.12 to 5.38) | 0.52 (−0.40 to 1.43) | inconclusive |
| VitalDB | D3 | 60 | 4.39 (−2.41 to 12.95) | 4.76 (−2.39 to 13.29) | −0.37 (−2.04 to 1.14) | inconclusive |
| VitalDB | D4 | 30 | 1.89 (−1.28 to 5.57) | 1.36 (−2.12 to 5.38) | 0.53 (−0.44 to 1.51) | inconclusive |
| VitalDB | D4 | 60 | 4.51 (−2.41 to 13.28) | 4.76 (−2.39 to 13.29) | −0.25 (−2.10 to 1.50) | inconclusive |
| VitalDB | R1 | 30 | 1.77 (−1.66 to 5.82) | 1.36 (−2.12 to 5.38) | 0.41 (−0.08 to 0.89) | no difference detected; practically equivalent |
| VitalDB | R1 | 60 | 4.97 (−2.01 to 13.39) | 4.76 (−2.39 to 13.29) | 0.22 (−0.49 to 0.83) | no difference detected; practically equivalent |

Classification of the version-minus-reference difference against a margin of ±1 percentage point, with the same four categories as E1.

##### Table S4.5k. E3: maximum absolute difference between version and reference log-OR curves, 0–60 minutes (descriptive)

| Cohort | Version | Maximum absolute difference (95% CI) |
| --- | --- | --- |
| MOVER | D1 | 0.007 (0.002–0.047) |
| MOVER | D2 | 0.019 (0.006–0.089) |
| MOVER | D3 | 0.078 (0.013–0.272) |
| MOVER | D4 | 0.075 (0.013–0.271) |
| VitalDB | D1 | 0.041 (0.010–0.094) |
| VitalDB | D2 | 0.047 (0.014–0.115) |
| VitalDB | D3 | 0.064 (0.018–0.164) |
| VitalDB | D4 | 0.063 (0.017–0.168) |
| VitalDB | R1 | 0.042 (0.008–0.092) |

Pointwise differences with 95% bands are shown in Supplementary Figure S4.6a.

##### Table S4.5l. E4: version 1.1 ratios of ORs per 10 minutes re-expressed at 30 and 60 minutes

| Cohort | Version | 30 minutes | 60 minutes |
| --- | --- | --- | --- |
| MOVER | D1 | 0.996 (0.991–0.999) | 0.992 (0.982–0.998) |
| MOVER | D2 | 0.988 (0.975–0.998) | 0.977 (0.950–0.997) |
| MOVER | D3 | 0.985 (0.953–1.013) | 0.971 (0.908–1.027) |
| MOVER | D4 | 0.984 (0.952–1.012) | 0.968 (0.906–1.023) |
| VitalDB | D1 | 1.003 (0.981–1.027) | 1.006 (0.963–1.055) |
| VitalDB | D2 | 0.999 (0.973–1.027) | 0.997 (0.947–1.054) |
| VitalDB | D3 | 0.990 (0.953–1.030) | 0.979 (0.909–1.062) |
| VitalDB | D4 | 0.994 (0.955–1.037) | 0.988 (0.912–1.075) |
| VitalDB | R1 | 1.006 (0.985–1.028) | 1.011 (0.970–1.057) |

Deterministic transformation (the per-10-minute ratio raised to the 3rd and 6th power, point estimates and CI limits alike); not a new test.

##### Table S4.5m. E5: attenuation of the log OR per 10 minutes, κ = θ_version / θ_reference

| Cohort | Version | Reference OR per 10 minutes (95% CI) | κ (95% CI) |
| --- | --- | --- | --- |
| MOVER | D1 | 1.080 (1.015–1.169) | 0.983 (0.970–0.991) |
| MOVER | D2 | 1.080 (1.015–1.169) | 0.950 (0.925–0.973) |
| MOVER | D3 | 1.080 (1.015–1.169) | 0.936 (0.563–1.069) |
| MOVER | D4 | 1.080 (1.015–1.169) | 0.930 (0.541–1.064) |
| VitalDB | D1 | 1.056 (0.970–1.153) | not estimable (CI of the reference OR includes 1) |
| VitalDB | D2 | 1.056 (0.970–1.153) | not estimable (CI of the reference OR |

| Cohort | Version | Reference OR per 10 minutes (95% CI) | κ (95% CI) |
| --- | --- | --- | --- |
| | | | includes 1) |
| VitalDB | D3 | 1.056 (0.970–1.153) | not estimable (CI of the reference OR includes 1) |
| VitalDB | D4 | 1.056 (0.970–1.153) | not estimable (CI of the reference OR includes 1) |
| VitalDB | R1 | 1.056 (0.970–1.153) | not estimable (CI of the reference OR includes 1) |

κ is reported only where the 95% CI of the reference OR excluded 1; the reference OR's CI is from the same 2,000 paired bootstrap resamples as κ.

##### Table S4.5n. Knot sensitivity: knots at each version's own quantiles (R0 knot algorithm)

| Cohort | Version | c (minutes) | Ratio of ORs, c vs 15 minutes (95% CI) | Bootstrap fit failures |
| --- | --- | --- | --- | --- |
| MOVER | D1 | 30 | 0.999 (0.975–1.024) | 0 |
| MOVER | D1 | 60 | 0.999 (0.953–1.045) | 0 |
| MOVER | D2 | 30 | 1.005 (0.967–1.044) | 0 |
| MOVER | D2 | 60 | 1.006 (0.932–1.083) | 0 |
| MOVER | D3 | 30 | 1.041 (0.941–1.158) | 0 |
| MOVER | D3 | 60 | 1.070 (0.845–1.357) | 0 |
| MOVER | D4 | 30 | 1.039 (0.939–1.158) | 0 |
| MOVER | D4 | 60 | 1.066 (0.841–1.352) | 0 |
| VitalDB | D1 | 30 | 1.015 (0.991–1.040) | 0 |
| VitalDB | D1 | 60 | 0.987 (0.947–1.022) | 0 |
| VitalDB | D2 | 30 | 1.016 (0.987–1.048) | 0 |
| VitalDB | D2 | 60 | 0.974 (0.921–1.012) | 0 |
| VitalDB | D3 | 30 | 1.016 (0.962–1.076) | 0 |
| VitalDB | D3 | 60 | 0.952 (0.864–1.048) | 0 |
| VitalDB | D4 | 30 | 1.016 (0.956–1.085) | 0 |
| VitalDB | D4 | 60 | 0.961 (0.863–1.074) | 0 |
| VitalDB | R1 | 30 | 1.014 (0.993–1.036) | 0 |
| VitalDB | R1 | 60 | 0.994 (0.958–1.029) | 0 |

Three distinct knots could be placed for the reference and for every version and phase.

##### Table S4.5o. Module I: association within tumor types

##### Table S4.5p. Group-specific ORs per 10 minutes

| Population | Group | n | Events | OR per 10 minutes (95% CI) |
| --- | --- | --- | --- | --- |
| Main MOVER cohort | Colorectal | 429 | 107 | 1.10 (0.99–1.22) |
| Main MOVER cohort | Pancreatic | 184 | 47 | 1.11 (1.03–1.19) |
| Main MOVER cohort | Gastric | 53 | masked | 1.06 (0.76–1.48) |
| Main MOVER cohort | Esophageal | 50 | 12 | 1.07 (0.80–1.42) |

| Population | Group | n | Events | OR per 10 minutes (95% CI) |
|---|---|---|---|---|
| Main MOVER cohort | Hepatobiliary | 14 | <11 | not reported separately (no interaction term) |
| VitalDB primary cohort | Colorectal | 648 | 164 | 0.99 (0.89–1.10) |
| VitalDB primary cohort | Gastric | 547 | 141 | 1.15 (1.03–1.28) |
| VitalDB primary cohort | Pancreatic | 131 | 34 | 1.00 (0.89–1.13) |
| MOVER arterial-line population | Colorectal | 79 | 40 | 1.05 (0.88–1.24) |
| MOVER arterial-line population | Pancreatic | 183 | 47 | 1.09 (1.02–1.17) |
| VitalDB arterial-line population | Colorectal | 242 | 84 | 0.97 (0.83–1.13) |
| VitalDB arterial-line population | Gastric | 368 | 103 | 1.14 (1.00–1.29) |
| VitalDB arterial-line population | Pancreatic | 128 | 32 | 1.04 (0.92–1.17) |

Exposure (linear, per 10 minutes) × tumor-type interaction added to each cohort's full model (Module A model in the arterial-line populations, which included only groups of at least 50 patients). Group-specific estimates were reported only for groups with at least 11 events and 11 non-events. Hepatobiliary resections in MOVER kept a main effect without an interaction term. Esophageal resections were present only in MOVER and are descriptive. All counts are exact; the esophageal (12) and hepatobiliary (<11) event counts, suppressed in internal reports, were recounted with the same cohort and outcome definitions (Supplementary File 2). [MOVER counts of 1 to 10 of patients or events are now shown as <11; see the opening of this file.]

##### Table S4.5q. Likelihood-ratio tests of the interaction

| Population | Role | n | Interaction df | LR $\chi^2$ | P |
|---|---|---|---|---|---|
| Main MOVER cohort | primary | 730 | 3 | 0.11 | 0.990 |
| VitalDB primary cohort | primary | 1,326 | 2 | 4.84 | 0.089 |
| MOVER arterial-line population | secondary | 262 | 1 | 0.22 | 0.642 |
| VitalDB arterial-line population | secondary | 738 | 2 | 2.65 | 0.266 |

##### Table S4.5r. Pre-specified heterogeneity rule (protocol v2.0 §2c.3)

| Cohort | Other cohort | (i) Interaction P < 0.05 | Groups eligible for (ii) | (ii) Largest and smallest groups in the same order in the other cohort | Verdict |
|---|---|---|---|---|---|
| Main MOVER cohort | VitalDB primary cohort | no | colorectal, gastric, pancreatic | no | no consistent heterogeneity |
| VitalDB | Main | no | colorectal, | no | no consistent |

| Cohort | Other cohort | (i) Interaction P < 0.05 | Groups eligible for (ii) | (ii) Largest and smallest groups in the same order in the other cohort | Verdict |
| --- | --- | --- | --- | --- | --- |
| primary cohort | MOVER cohort | | gastric, pancreatic | | heterogeneity |

Heterogeneity was to be claimed only if both (i) and (ii) held in a cohort; otherwise the result is "no consistent heterogeneity".

#### Table S4.5s. Sensitivity models without case duration or without ASA class (protocol v2.0 §2.6)

| Cohort | Model | n | Events | OR per 10 minutes (95% CI) | P (linear) | Spline overall $\chi^2$ (2 df) | P (spline) |
| --- | --- | --- | --- | --- | --- | --- | --- |
| Main MOVER cohort | Full model | 730 | 183 | 1.10 (1.04–1.17) | 0.001 | 11.29 | 0.004 |
| Main MOVER cohort | (a) Without log case duration | 730 | 183 | 1.17 (1.10–1.23) | <0.001 | 32.89 | <0.001 |
| Main MOVER cohort | (b) Without ASA class | 730 | 183 | 1.11 (1.05–1.17) | <0.001 | 12.53 | 0.002 |
| VitalDB primary cohort | Full model | 1,326 | 339 | 1.05 (0.98–1.12) | 0.154 | 2.06 | 0.358 |
| VitalDB primary cohort | (a) Without log case duration | 1,326 | 339 | 1.15 (1.08–1.22) | <0.001 | 20.01 | <0.001 |
| VitalDB primary cohort | (b) Without ASA class | 1,326 | 339 | 1.05 (0.98–1.12) | 0.160 | 2.00 | 0.367 |

Linear exposure per 10 minutes, or restricted cubic spline with knots at 1.00, 15.00 and 73.90 minutes (overall Wald test, 2 df). Full model: the cohort's primary covariates. No fit failed, including the stability check. P values are given to three decimals as in the source report.

### A12.10 S4.6 Figures of the registered modules

*Moved from Supplementary Digital Content (S1–S12), section S4.6 (draft v8).*

**Figure S4.6a.** Module E, E3: difference between the log-OR curve of each processed version and that of the reference series (version minus reference), with each curve taken relative to its value at 15 minutes (dotted vertical line), from 0 to 60 minutes with MAP below 65 mmHg. Lines show point estimates and shaded bands pointwise 95% CIs from 2,000 paired bootstrap resamples; the dashed line marks no difference. Left, MOVER arterial-line population (n = 320); right, VitalDB arterial-line population (n = 738). D1, one value every 3 minutes; D2, one value every 5 minutes; D3, median of each 5-minute window; D4, D3 followed by percentile binning; R1 (VitalDB only), per-minute series compared with the native signal. Restricted cubic splines with knots at 1.00, 15.00 and 73.90 minutes in every version. The maximum absolute differences are given in Supplementary Table S4.5k. Curves are averaged over phases.

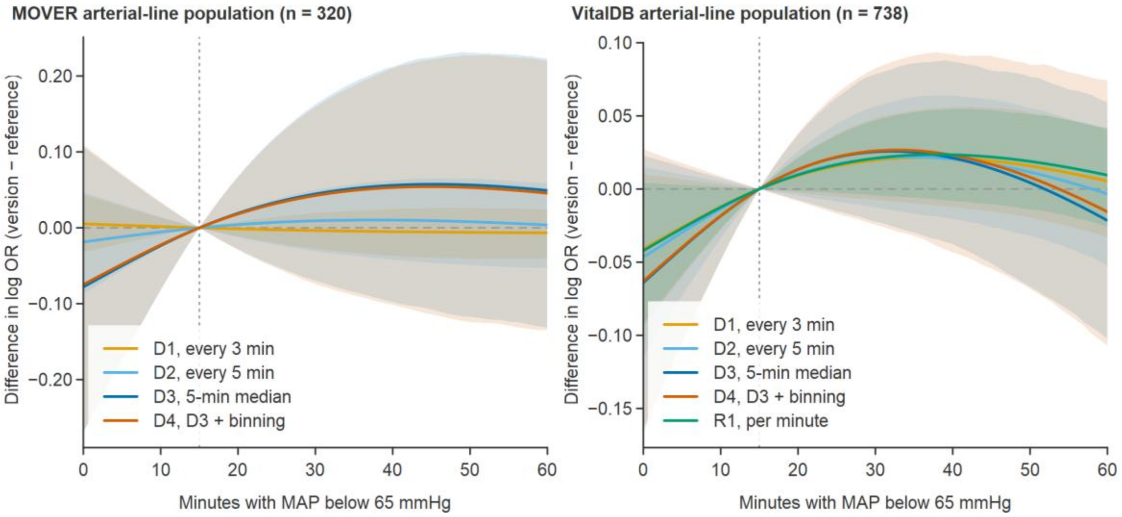

**Figure S4.6b.** Module I: OR per 10 minutes with MAP below 65 mmHg (95% CI; logarithmic axis) within tumor types, from an exposure × tumor-type interaction added to the full model of the main MOVER cohort (left; n = 730) and the VitalDB primary cohort (right; n = 1,326). Labels give the number of patients and of events in each group. The dashed line marks an OR of 1. The likelihood-ratio test of the interaction is shown below each panel. Hepatobiliary resections in MOVER (n = 14) kept a main effect without an interaction term and are not shown; esophageal resections were present only in MOVER and are descriptive. Result of the pre-specified rule: no consistent heterogeneity (Supplementary Table S4.5r).

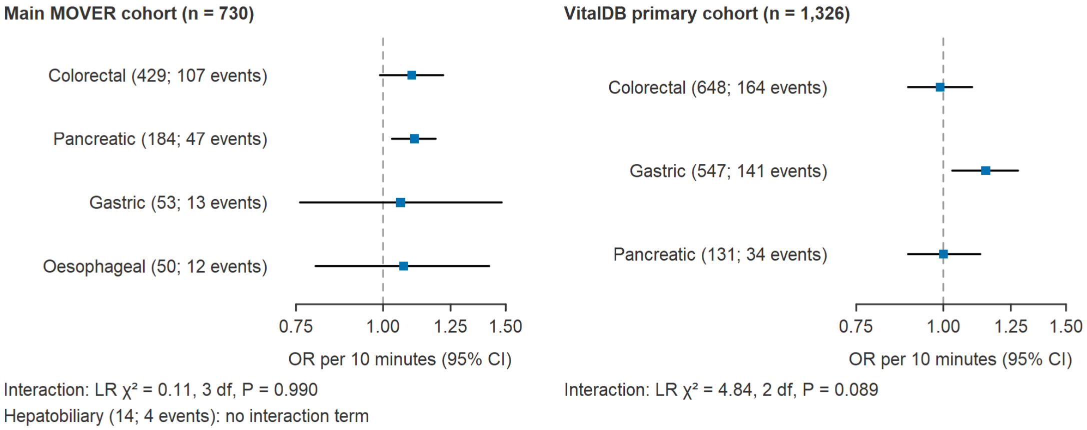

**Figure S4.6c.** Module F: proportion of replicates in which the version 1.1 rule declared the processed estimate changed (CI excludes 1), negligible (CI includes 1 and lies within 0.95–1.05) or inconclusive, for each population (P1–P4s) and processed version (D1, one value every 3 minutes; D2, every 5 minutes; D3, 5-minute medians; D4, D3 followed by percentile binning), with outcomes simulated under harm from cumulative minutes below 65 mmHg (M1, top) or from minutes in episodes shorter than 3 minutes (M5, bottom); main scenarios (target OR 1.10 per 10 minutes), 1,000 replicates each. True ratios and attenuation for every scenario and version are in Supplementary Table S4.5b.

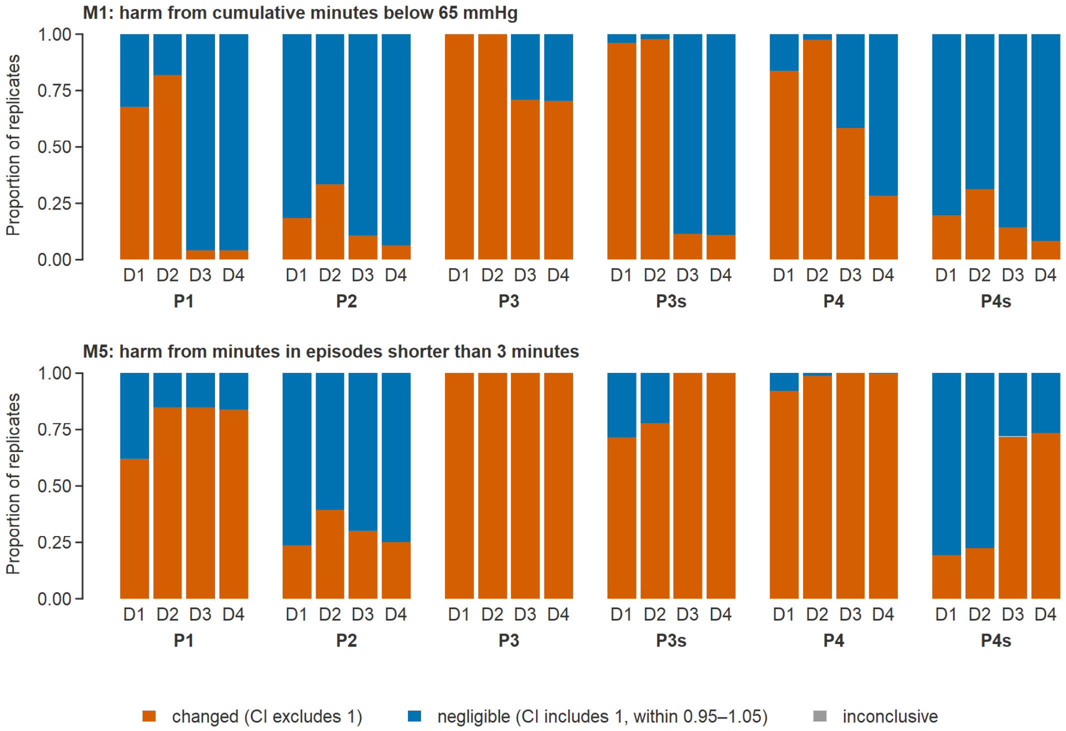

#### A12.11 S5.1 Post hoc set 1: vasopressors and robustness

*Moved from Supplementary Digital Content (S1–S12), section S5.1 (draft v8).*

Plan tag u23-plan-r1 (commit 206e028); code frozen u23-prereal-freeze (087a6ac); results u23-real-r1 (fb791fa), 20 October 2026.

**Table S5.1a. Intraoperative vasopressor use in MOVER by cumulative minutes with MAP below 65 mmHg (exposure and medication data only; infusion = dose unit per minute or per hour, or "infusion" in the drug or display name; otherwise bolus; percentages within each exposure group)**

| MAP < 65 minutes | n | None | Bolus only | Infusion (any) |
|---|---|---|---|---|
| 0 | 149 | 84 (56.4%) | masked | <11 |
| >0–5 | 139 | 29 (20.9%) | masked | <11 |
| >5–15 | 171 | 14 (8.2%) | 142 (83.0%) | 15 (8.8%) |
| >15–30 | 104 | <11 | 87 (83.7%) | <11 |
| >30 | 167 | <11 | masked | 49 (29.3%) |
| All | 730 | 137 (18.8%) | 508 (69.6%) | 85 (11.6%) |

##### Table S5.1b. Vasopressor use by drug (a surgery may have both boluses and infusions)

| Drug | Surgeries with a bolus | Surgeries with an infusion | Bolus records | Infusion records |
|---|---|---|---|---|
| Phenylephrine | 479 | 75 | 3,546 | 874 |
| Norepinephrine | <11 | <11 | 30 | 137 |
| Epinephrine | <11 | <11 | 10 | 13 |
| Vasopressin | 64 | <11 | 483 | 40 |
| Ephedrine | 381 | 0 | 1,333 | 0 |

Data quality: 0 vasopressor records in the time window lacked a dose unit, and fewer than 11 surgeries were classed as infusion from the drug or display name alone. Vasopressors were given in 593 surgeries, as in the pre-specified sensitivity analysis.

##### Table S5.1c. Association with prolonged stay, with and without vasopressor infusion (MOVER)

| Analysis | n | Events | OR per 10 minutes (95% CI) | P (linear) | Spline overall P |
|---|---|---|---|---|---|
| Reference: primary model (as reported: 1.10, 1.04–1.17; spline P = 0.004) | 730 | 183 | 1.10 (1.04–1.17) | <0.001 | 0.004 |
| (a) + any vasopressor infusion (indicator) | 730 | 183 | 1.10 (1.04–1.17) | 0.001 | 0.006 |

| Stratum | n | Events | OR per 10 minutes (95% CI) |
|---|---|---|---|
| No vasopressor infusion | 645 | 147 | 1.10 (1.03–1.18) |
| Any vasopressor infusion | 85 | 36 | 1.10 (1.00–1.20) |

Likelihood-ratio test of the exposure × infusion interaction (1 df): $\chi^2 = 0.01$, $P = 0.905$. Expectation recorded before the analysis (not a decision rule): if the association mainly reflected refractory hypotension as a marker of severity, the OR in patients without infusion should be close to 1 and clearly smaller than in patients with infusion. Because stratifying on infusion selects on an event that follows hypotension, the results are descriptive only.

##### Table S5.1d. VitalDB primary population (Module B full model; spline knots 1, 15 and 73.9 minutes), with the MOVER time-weighted average for comparison in (c)

(a) Excluding surgeries with intraoperative transfusion (red cells or fresh frozen plasma; n = 58 excluded)

| Analysis | n | Events | OR per 10 minutes (95% CI) | P (linear) | Spline overall P |
|---|---|---|---|---|---|
| Reference: VitalDB full model (Module B: 1.05, 0.98–1.12; spline P = 0.358) | 1,326 | 339 | 1.05 (0.98–1.12) | 0.154 | 0.358 |
| (a) Excluding surgeries with intraoperative transfusion (excluded n = 58) | 1,268 | 313 | 1.03 (0.96–1.11) | 0.377 | 0.676 |

(b) Tertiles of case duration (cut-points from the VitalDB distribution; log case duration retained in each tertile and in the interaction model). Interaction (likelihood ratio, 2 df): $\chi^2 = 4.41$, $P = 0.110$.

| Tertile | Case duration (minutes) | n | Events | OR per 10 minutes (95% CI) |
|---|---|---|---|---|
| T1 | 70–200 | 453 | 64 | 1.05 (0.84–1.32) |
| T2 | 201–281 | 433 | 128 | 0.91 (0.78–1.07) |
| T3 | 282–1030 | 440 | 147 | 1.12 (1.03–1.21) |

(c) Time-weighted average below 65 mmHg (AUC65 divided by monitored minutes; linear full model)

| Exposure | n | OR per IQR (95% CI) | P |
|---|---|---|---|
| VitalDB: TWA65 (per IQR, 0.58 mmHg) | 1,326 | 1.12 (0.99–1.27) | 0.068 |
| MOVER: TWA65 (pre-specified sensitivity analysis; per IQR, 0.41 mmHg) | 730 | 1.25 (1.10–1.43) | as reported |

(d) Log postoperative stay among survivors (linear regression; full-model covariates)

| Contrast | Survivors with stay > 0 (n) | Ratio of geometric mean postoperative stay (95% CI) |
|---|---|---|
| Per 10 minutes | 1,318 | 1.009 (0.996–1.023) |
| Per 60 minutes | 1,318 | 1.056 (0.975–1.144) |

**Table S5.1e. MOVER postoperative stay re-expressed per 60 minutes (not a new model: the saved per-10-minute estimate of the log postoperative stay model among survivors, n = 720–729, raised to the 6th power, as were its confidence limits; approximate days = 4.1 × (ratio − 1), an approximation because the ratio applies to the geometric mean)**

| Contrast | Ratio of geometric mean postoperative stay (95% CI) | Illustrative difference at the median stay of 4.1 days (not an arithmetic-mean difference) |
|---|---|---|
| Per 10 minutes (saved estimate) | 1.026 (1.009–1.042) | — |
| Per 60 minutes = (per 10 minutes)^6 | 1.164 (1.058–1.281) | 0.67 (0.24 to 1.15) |

### A12.12 S5.2 Post hoc set 2: clinical translation

*Moved from Supplementary Digital Content (S1–S12), section S5.2 (draft v8).*

Plan tag u24-plan-r1 (commit 4ab4c70); code frozen u24-prereal-freeze (61d375c); results u24-real-r1 (8da08b3), 20 October 2026. Bootstrap: 2,000 resamples.

E-values for unmeasured confounding (Module D): MOVER, linear OR per 10 minutes 1.28 (confidence limit 1.16), 60 versus 0 minutes 1.78 (1.00); VitalDB, 1.18 (1.00) and 1.55 (1.00).

Note on Table S5.2e: the three contrasts cover intervals of different widths (15, 15 and 30 minutes) and should not be compared directly; under the linear model an OR of 1.10 per 10 minutes implies about 1.15 for a 15-minute and 1.33 for a 30-minute interval. The equal-slope test is in Table S5.4f.

**Table S5.2a. Absolute risk of the primary outcome (prolonged stay or in-hospital death) for two reference patients**

Reference patient A: 55 years, male, ASA 1–2, laparoscopic colorectal, median case duration, no hypertension, diabetes, CKD or anemia. Reference patient B: 75 years, male, ASA 3, open pancreatic, 75th-percentile case duration, hypertension and diabetes (no CKD or anemia). Spline model (knots 1/15/73.9) with all primary-model covariates; 95% CI by the delta method on the logit scale; risk differences by the delta method on the probability scale.

**MOVER (primary model, n = 730)**

| Reference patient | Case duration (min) | MAP < 65 (min) | Predicted probability (95% CI) | Risk difference vs 0 min, percentage points (95% CI) |
| --- | --- | --- | --- | --- |
| A | 342 | 0 | 13.5% (7.4–23.3) | — |
| A | 342 | 15 | 14.1% (8.0–23.8) | 0.6 (-3.2 to 4.4) |
| A | 342 | 30 | 15.3% (8.2–26.7) | 1.8 (-4.7 to 8.3) |
| A | 342 | 60 | 19.3% (10.1–33.8) | 5.8 (-3.3 to 14.9) |
| B | 495 | 0 | 8.8% (3.5–20.1) | — |
| B | 495 | 15 | 9.2% (4.0–19.7) | 0.4 (-2.1 to 3.0) |
| B | 495 | 30 | 10.0% (4.4–21.0) | 1.2 (-3.1 to 5.5) |
| B | 495 | 60 | 12.8% (6.0–25.4) | 4.1 (-1.9 to 10.0) |

**VitalDB (Module B full model, n = 1,326; case duration = anesthesia duration)**

| Reference patient | Case duration (min) | MAP < 65 (min) | Predicted probability (95% CI) | Risk difference vs 0 min, percentage points (95% CI) |
| --- | --- | --- | --- | --- |
| A | 245 | 0 | 22.0% (16.6–28.5) | — |
| A | 245 | 15 | 22.8% (17.1–29.8) | 0.9 (-3.4 to 5.1) |
| A | 245 | 30 | 24.0% (17.0–32.6) | 2.0 (-4.8 to 8.8) |
| A | 245 | 60 | 26.9% (18.4–37.4) | 4.9 (-3.7 to 13.5) |
| B | 305 | 0 | 28.7% (15.9–46.3) | — |
| B | 305 | 15 | 29.8% (16.9–47.1) | 1.1 (-4.0 to 6.1) |
| B | 305 | 30 | 31.1% (17.5–49.0) | 2.4 (-5.6 to 10.3) |
| B | 305 | 60 | 34.5% (19.9–52.8) | 5.7 (-3.9 to 15.4) |

#### Table S5.2b. Potential impact fractions (g-computation) — *if the association were causal*

Covariates held at their observed values; exposure set to each scenario; spline model; mean predicted probability over the cohort. 95% CI: 2000 nonparametric bootstrap resamples, refitting the model each time (fixed knots), percentile intervals. Failed refits: MOVER 0, VitalDB 0.

##### MOVER (n = 730)

| Scenario | Expected proportion (95% CI) | Absolute difference, percentage points (95% CI) | Potential impact fraction (95% CI) |
| --- | --- | --- | --- |
| Observed (model-fitted) | 25.1% (21.9–28.2) | — | — |
| (a) No hypotension (0 min) | 22.3% (17.5–27.5) | 2.8 (-1.4 to 6.8) | 11.1% (-5.5–27.0) |
| (b) Capped at 15 min (engine-based exposure scenario) | 22.7% (19.3–26.0) | 2.3 (0.8 to 4.1) | 9.4% (3.3–16.7) |
| (c) Capped at 30 min | 23.1% (19.9–26.3) | 1.9 (0.8 to 3.3) | 7.7% (3.2–13.0) |
| (d) Each episode truncated at 5 min | 24.0% (20.9–27.1) | 1.1 (0.4 to 1.8) | 4.2% (1.8–7.3) |

##### VitalDB (n = 1,326)

| Scenario | Expected proportion (95% CI) | Absolute difference, percentage points (95% CI) | Potential impact fraction (95% CI) |
| --- | --- | --- | --- |
| Observed (model-fitted) | 25.6% (23.2–28.0) | — | — |
| (a) No hypotension (0 min) | 24.4% (20.4–28.5) | 1.2 (-2.2 to 4.4) | 4.7% (-8.7–17.4) |
| (b) Capped at 15 min (engine-based exposure scenario) | 24.9% (22.4–27.4) | 0.7 (-0.3 to 1.7) | 2.6% (-1.2–6.6) |
| (c) Capped at 30 min | 25.2% (22.8–27.5) | 0.4 (-0.2 to 1.0) | 1.5% (-0.9–4.1) |
| (d) Each episode truncated at 5 min | 25.1% (22.8–27.6) | 0.4 (-0.2 to 1.0) | 1.7% (-0.7–4.1) |

These figures assume that the association is causal and fully explained by hypotension; they are not estimates of the effect of any intervention.

**Table S5.2c. Model-based probability of discharge by postoperative day 4 and day 5 (MOVER; $1 - S(t)$ from cause-specific Cox models with deaths censored, not a cumulative incidence that accounts for competing death)**

Cause-specific Cox models exactly as in the post hoc time-to-event analysis ($n = 730$ with postoperative stay > 0; 720–729 discharges alive; in-hospital deaths censored, fewer than 11 — the model-based net probability is $1 - S(t)$ with death censored, not an actual cumulative incidence accounting for competing death). Primary: piecewise model (exposure HR per 10 min for days 0–5, 5–10 and >10, covariate effects shared); proportional-hazards model shown alongside. Reference patients as in Table S5.2a. The refitted piecewise HRs reproduce the saved estimates (maximum difference 4.9e-15).

| Model | Reference patient | MAP < 65 (min) | Day | Net discharge probability with death censored (95% CI) |
|---|---|---|---|---|
| Piecewise (primary) | A | 0 | 4 | 74.1% (64.7–81.0) |
| Piecewise (primary) | A | 0 | 5 | 83.8% (75.5–89.3) |
| Proportional hazards | A | 0 | 4 | 68.5% (59.3–75.7) |
| Proportional hazards | A | 0 | 5 | 78.6% (70.0–84.8) |
| Piecewise (primary) | A | 30 | 4 | 55.2% (45.2–63.4) |
| Piecewise (primary) | A | 30 | 5 | 66.2% (55.7–74.2) |
| Proportional hazards | A | 30 | 4 | 64.3% (55.0–71.6) |
| Proportional hazards | A | 30 | 5 | 74.7% (65.7–81.3) |
| Piecewise (primary) | A | 60 | 4 | 38.0% (25.8–48.2) |
| Piecewise (primary) | A | 60 | 5 | 47.5% (33.3–58.7) |
| Proportional hazards | A | 60 | 4 | 60.0% (49.8–68.1) |
| Proportional hazards | A | 60 | 5 | 70.5% (60.2–78.2) |
| Piecewise (primary) | B | 0 | 4 | 46.4% (33.2–57.0) |
| Piecewise | B | 0 | 5 | 56.9% (42.2–67.9) |

| Model | Reference patient | MAP < 65 (min) | Day | Net discharge probability with death censored (95% CI) |
|---|---|---|---|---|
| (primary) | | | | |
| Proportional hazards | B | 0 | 4 | 39.2% (27.9–48.7) |
| Proportional hazards | B | 0 | 5 | 48.5% (35.6–58.8) |
| Piecewise (primary) | B | 30 | 4 | 31.0% (21.9–39.1) |
| Piecewise (primary) | B | 30 | 5 | 39.4% (28.5–48.6) |
| Proportional hazards | B | 30 | 4 | 35.7% (26.0–44.2) |
| Proportional hazards | B | 30 | 5 | 44.6% (33.3–53.9) |
| Piecewise (primary) | B | 60 | 4 | 19.8% (12.3–26.7) |
| Piecewise (primary) | B | 60 | 5 | 25.8% (16.3–34.1) |
| Proportional hazards | B | 60 | 4 | 32.5% (23.7–40.3) |
| Proportional hazards | B | 60 | 5 | 40.9% (30.5–49.7) |

Piecewise exposure HR per 10 minutes: days 0–5 0.84; days 5–10 0.99; >10 days 1.01. Proportional-hazards HR per 10 minutes 0.96.

**Table S5.2d. Quality-indicator performance by recording resolution (MOVER arterial-line population; exposure only)**

Full resolution = Module A reference (R1); 5-min median = Module A version D3 (start 0; range over starts 0–4 shown). "Flagged" means that the case meets the listed low-MAP duration criterion; the engine-based classifications are not complete implementations of the quality measures. The MPOG measures BP-03, BP-01 and BP-06 count a case as failing when cumulative time with MAP below 65 mmHg exceeds 15 minutes, or with MAP below 55 mmHg exceeds 20 or 10 minutes (measure specifications at measures.mpog.org/Spec/Public/34, /11 and /83, accessed 21 October 2026). The indicators here use "at least", which also counts cases with exactly that many minutes, so they approximate the MPOG measures. The ePreop31 measure of the ASA quality registry (2026 specification) counts MAP below 65 mmHg for a cumulative 15 minutes or more, matching the first indicator's duration boundary but not establishing equivalence to the full measure specification; in the main MOVER cohort, 13 patients had exactly 15 minutes.

| Indicator | n | Flagged, full resolution | Flagged, 5-min median (start 0) | Both flagged | Full only | 5-min only | Neither | Net change, percentage points | Range over 5 window starts | Direction |
|---|---|---|---|---|---|---|---|---|---|---|
| MAP < 65 for ≥15 min (≈ BP-03) | 320 | 55.6% | 49.7% | 156 | 22 | 3 | 139 | -5.9 | -9.4 to -5.9 | Fewer cases flagged at 5-min resolution |
| MAP < 55 for ≥20 min (≈ BP-01) | 320 | 9.7% | 6.2% | 20 | 11 | 0 | 289 | -3.4 | -4.1 to -3.4 | Fewer cases flagged at 5-min resolution |
| MAP < 55 for ≥10 min (≈ BP-06) | 320 | 20.3% | 15.3% | 46 | 19 | 3 | 252 | -5.0 | -7.8 to -5.0 | Fewer cases flagged at 5-min resolution |

#### Table S5.2e. Segment-wise reading of the dose–response curve (spline models)

##### MOVER

| Contrast | OR (95% CI) | P |
| --- | --- | --- |
| 15 vs 0 minutes | 1.05 (0.76–1.45) | 0.754 |
| 30 vs 15 minutes | 1.10 (0.90–1.34) | 0.367 |
| 60 vs 30 minutes | 1.33 (1.12–1.58) | 0.001 |
| 60 vs 0 minutes | 1.53 (0.83–2.83) | 0.175 |

##### VitalDB

| Contrast | OR (95% CI) | P |
| --- | --- | --- |
| 15 vs 0 minutes | 1.05 (0.82–1.34) | 0.682 |
| 30 vs 15 minutes | 1.06 (0.92–1.22) | 0.385 |
| 60 vs 30 minutes | 1.17 (0.93–1.46) | 0.187 |
| 60 vs 0 minutes | 1.30 (0.84–2.04) | 0.242 |

#### Table S5.2f. Hypotension minutes removed under hypothetical caps (exposure only; not an effect estimate)

Episodes: consecutive MAP < 65 intervals with no gap longer than the 15-minute carry-forward limit (same engine as the primary exposure; sums equal the primary exposure case by case).

##### MOVER (n = 730)

| Item | Value |
| --- | --- |
| Episodes per case, median (IQR) | 3 (1–7) |
| Cases with no episode | 149 (20.4%) |
| Episode duration, min: median (IQR); P90 | 2.0 (1.0–4.0); 8.0 |
| Share of cumulative MAP < 65 minutes in episodes ≥10 min | 30.8% |
| Cumulative minutes, observed: median (IQR); P90 | 9.0 (2.0–26.8); 63.1 |
| Each episode truncated at 10 min | 9.0 (2.0–24.0); 52.1 |
| Each episode truncated at 5 min | 8.0 (2.0–20.0); 43.1 |
| ≥15 minutes, observed | 284 (38.9%) |
| ≥15 minutes, truncated at 10 min | 275 (37.7%) |
| ≥15 minutes, truncated at 5 min | 241 (33.0%) |

##### VitalDB (n = 1,326)

| Item | Value |
| --- | --- |
| Episodes per case, median (IQR) | 3 (1–5) |
| Cases with no episode | 189 (14.3%) |
| Episode duration, min: median (IQR); P90 | 3.0 (2.0–5.0); 9.0 |
| Share of cumulative MAP < 65 minutes in episodes ≥10 min | 32.7% |

| Item | Value |
| --- | --- |
| Cumulative minutes, observed: median (IQR); P90 | 10.0 (3.0–21.0); 38.0 |
| Each episode truncated at 10 min | 10.0 (3.0–19.0); 35.0 |
| Each episode truncated at 5 min | 8.0 (3.0–15.0); 25.0 |
| ≥15 minutes, observed | 495 (37.3%) |
| ≥15 minutes, truncated at 10 min | 466 (35.1%) |
| ≥15 minutes, truncated at 5 min | 364 (27.5%) |

**Table S5.2g. Distribution of hypotension burden (MOVER; exposure only)**

| Characteristic | Category | n | MAP < 65 minutes, median (IQR) | > 30 minutes |
| --- | --- | --- | --- | --- |
| Age | <65 | 370 | 10 (2–24) | 70 (18.9%) |
| Age | 65–74 | 204 | 9 (3–32) | 53 (26.0%) |
| Age | ≥75 | 156 | 8 (3–35) | 44 (28.2%) |
| ASA | ≤2 | 114 | 5 (0–18) | <11 |
| ASA | ≥3 | 616 | 10 (3–31) | masked |
| Procedure | Colorectal | 429 | 6 (0–16) | 48 (11.2%) |
| Procedure | Pancreatic | 184 | 36 (13–67) | 102 (55.4%) |
| Procedure | Gastric | 53 | 4 (0–10) | <11 |
| Procedure | Esophageal | 50 | 8 (4–23) | <11 |
| Procedure | Hepatobiliary | 14 | 7 (2–10) | <11 |
| Approach | Open | 206 | 20 (5–53) | 79 (38.3%) |
| Approach | Laparoscopic or robotic | 524 | 7 (1–20) | 88 (16.8%) |
| Case duration tertile | T1 (61–274 min) | 244 | 4 (0–10) | <11 |
| Case duration tertile | T2 (274–422 min) | 243 | 7 (3–20) | masked |
| Case duration tertile | T3 (422–1258 min) | 243 | 33 (9–65) | 125 (51.4%) |

#### A12.13 S5.3 Post hoc set 2 and exploratory set 3: harder outcomes

*Moved from Supplementary Digital Content (S1–S12), section S5.3 (draft v8).*

Tables S5.3a–S5.3d are from set 2 (u24-real-r1); Tables S5.3e–S5.3f are from exploratory set 3 (plan tag u24b-plan-r1, commit 164dc6e; frozen u24b-prereal-freeze, 6f09091; results u24b-real-r1, a2b4c34; logistf 1.26.1). Return to the operating room for an operative procedure (Table S5.3e, last line) excludes, in addition to the minor procedures of the sensitivity definition, records beginning with interventional radiology or gastrointestinal endoscopy and records of drain insertion, thoracentesis, pericardiocentesis, echocardiography, ERCP, sigmoidoscopy, pouchoscopy, inferior vena cava filter, bone marrow aspiration, tube check and cystoscopy.

**Table S5.3a. Acute kidney injury (KDIGO creatinine criteria) — event counts below the pre-specified threshold**

Baseline: most recent creatinine within 30 days before entering the operating room (MOVER; laboratory records of the same patient within the time window) or the preoperative creatinine field (VitalDB). Postoperative: all creatinine values within 7 days after leaving the operating room (MOVER) or after the end of surgery (VitalDB). AKI: rise ≥0.3 mg/dL within 48 h or ≥1.5× baseline within 7 days; stage ≥2: ≥2.0× baseline. Excluded: no baseline, no postoperative value, or baseline >4 mg/dL. Pre-specified rule: with fewer than 30 events, only counts and unadjusted proportions are given (no model, no inverse-probability weighting).

#### MOVER

Evaluable 120; AKI stage ≥1: 17; stage ≥2: <11. Both are below 30 events, so only counts and unadjusted proportions are given.

| MAP < 65 (min) | n | AKI (≥ stage 1) |
| --- | --- | --- |
| 0 | 24 | <11 |
| >0–15 | 51 | <11 |
| >15–30 | 16 | 0 (0.0%) |
| >30 | 29 | <11 |

| Group | n | Age, median (IQR) | ASA ≥ 3 | Colorectal | MAP < 65 min, median (IQR) | No baseline creatinine | Baseline but no postoperative creatinine |
|---|---|---|---|---|---|---|---|
| Included (evaluable) | 120 | 64 (57–73) | 109 (90.8%) | 58 (48.3%) | 9 (2–29) | 0 (0.0%) | 0 (0.0%) |
| Excluded | 610 | 64 (55–73) | 507 (83.1%) | 371 (60.8%) | 9 (2–26) | masked | <11 |

#### VitalDB

Evaluable 1,223; AKI stage ≥1: 25; stage ≥2: 5. Both are below 30 events, so only counts and unadjusted proportions are given.

| MAP < 65 (min) | n | AKI (≥ stage 1) |
|---|---|---|
| 0 | 171 | 2 (1.2%) |
| >0–15 | 619 | 11 (1.8%) |
| >15–30 | 253 | 3 (1.2%) |
| >30 | 180 | 9 (5.0%) |

| Group | n | Age, median (IQR) | ASA ≥ 3 | Colorectal | MAP < 65 min, median (IQR) | No baseline creatinine | Baseline but no postoperative creatinine |
|---|---|---|---|---|---|---|---|
| Included (evaluable) | 1,223 | 64 (56–72) | 75 (6.1%) | 587 (48.0%) | 10 (3–21) | 0 (0.0%) | 0 (0.0%) |
| Excluded | 103 | 62 (56–70) | 11 (10.7%) | 61 (59.2%) | 11 (2–24) | 0 (0.0%) | 94 (91.3%) |

**Arterial-line populations (Module A): AKI by exposure group under the two recording resolutions** — the ratio of ORs could not be estimated (events below threshold).

A-MOVER: evaluable 66; AKI <11 (below 30 events: counts only).

| MAP < 65 (min) | AKI/n, full resolution | AKI/n, 5-min median (start 0) |
| --- | --- | --- |
| 0 | <11/<11 | <11/23 |
| >0–15 | <11/29 | <11/masked |
| >15–30 | 0/<11 | <11/<11 |
| >30 | <11/24 | <11/19 |

A-VitalDB: evaluable 673; AKI 16 (below 30 events: counts only).

| MAP < 65 (min) | AKI/n, full resolution | AKI/n, 5-min median (start 0) |
| --- | --- | --- |
| 0 | 0/1 | 3/187 |
| >0–15 | 8/413 | 5/271 |
| >15–30 | 2/131 | 3/109 |
| >30 | 6/128 | 5/106 |

**Table S5.3b. Further procedure during the same admission (reoperation, planned or unplanned; MOVER)**

Another surgery record for the same patient starting after this surgery left the operating room and before hospital discharge. This includes planned and unplanned procedures and is not a validated complication endpoint. Sensitivity: records whose procedure name matches TRACHEOSTOMY, GASTROSTOMY, CENTRAL LINE, PORT, CATHETER, BRONCHOSCOPY, ENDOSCOPY, EGD, COLONOSCOPY, WOUND VAC or DRESSING (whole word) are not counted. Covariates as in the primary model.

| Outcome | n | Events | Rule | OR per 10 minutes (95% CI) | P (linear) | Spline overall P |
|---|---|---|---|---|---|---|
| Any reoperation (primary definition) | 730 | 78 | ≥50 events and non-events: full model | 1.07 (1.00–1.14) | 0.046 | 0.066 |
| Excluding minor procedures (sensitivity) | 730 | 51 | ≥50 events and non-events: full model | 1.12 (1.04–1.20) | 0.002 | 0.007 |

##### Table S5.3c. Non-home discharge among survivors (MOVER)

Post hoc plan definition (primary for this set): discharge disposition not containing "Home" (home routine, home health and hospice at home count as home). Pre-specified secondary-outcome classification: disposition not starting with "Home" (hospice at home counts as non-home; the two differ for fewer than 11 patients). The main text reports the plan definition with the full model and, for comparison, the pre-specified secondary analysis (reduced model, below). Exploratory set 3 and post hoc set 4 used the pre-specified classification (64 events).

| Outcome | n | Events | Rule | OR per 10 minutes (95% CI) | P (linear) | Spline overall P |
|---|---|---|---|---|---|---|
| Non-home discharge, post hoc plan definition (primary for this set) | 720–729 | masked | ≥50 events and non-events: full model | 1.12 (1.05–1.21) | <0.001 | 0.002 |
| Non-home discharge, pre-specified secondary-outcome classification | 720–729 | 64 | ≥50 events and non-events: full model | 1.12 (1.05–1.20) | <0.001 | 0.001 |

Pre-specified secondary outcome (reduced model: exposure + age + ASA + colorectal vs other + approach): n = 720–729, 64 events; OR per 10 minutes 1.11 (1.05–1.18).

##### Table S5.3d. Composite (MOVER): in-hospital death, reoperation (primary definition), AKI stage ≥2 or non-home discharge

AKI stage ≥2 can be assessed only in evaluable cases (16% of the cohort); other cases were assigned no AKI stage ≥2 component in the original composite calculation. This coding does not establish that AKI was absent. The original composite is retained for transparent reporting and should not be interpreted as fully ascertained postoperative morbidity.

| Outcome | n | Events | Rule | OR per 10 minutes (95% CI) | P (linear) | Spline overall P |
|---|---|---|---|---|---|---|
| Composite | 730 | masked | ≥50 events and non-events: full model | 1.08 (1.02–1.14) | 0.005 | 0.003 |

Components: in-hospital death <11; reoperation 78; AKI stage ≥2 <11; non-home discharge (post hoc plan definition) [masked]; any [masked]. With the pre-specified classification of non-home discharge (64 events), the composite has 128 events; this version was used in Tables S5.3e, S5.3f, S5.4f and S5.5d.

##### Table S5.3e. Dose–response shape for hard outcomes (MOVER; spline knots 1/15/73.9)

**Reoperation, excluding minor procedures (sensitivity definition of Table S5.3b)** — n = 730, events 51, spline overall P 0.007

| Contrast | OR (95% CI) | P |
| --- | --- | --- |
| 15 vs 0 minutes | 1.51 (0.92–2.47) | 0.100 |
| 30 vs 15 minutes | 1.37 (1.01–1.86) | 0.046 |
| 60 vs 30 minutes | 1.46 (1.15–1.85) | 0.002 |
| 60 vs 0 minutes | 3.02 (1.15–7.89) | 0.024 |

**Non-home discharge, pre-specified secondary-outcome classification (survivors)** — n = 720–729, events 64, spline overall P 0.001

| Contrast | OR (95% CI) | P |
| --- | --- | --- |
| 15 vs 0 minutes | 1.75 (1.09–2.82) | 0.021 |
| 30 vs 15 minutes | 1.50 (1.11–2.03) | 0.008 |
| 60 vs 30 minutes | 1.53 (1.22–1.91) | <0.001 |
| 60 vs 0 minutes | 4.02 (1.58–10.26) | 0.004 |

**Composite: death, reoperation, AKI stage ≥2 or non-home discharge (pre-specified classification of non-home discharge)** — n = 730, events 128, spline overall P 0.003

| Contrast | OR (95% CI) | P |
| --- | --- | --- |
| 15 vs 0 minutes | 1.59 (1.12–2.25) | 0.009 |
| 30 vs 15 minutes | 1.38 (1.11–1.71) | 0.003 |
| 60 vs 30 minutes | 1.32 (1.11–1.57) | 0.002 |
| 60 vs 0 minutes | 2.90 (1.49–5.66) | 0.002 |

**Return to the operating room for an operative procedure (exploratory; Firth logistic regression, logistf 1.26.1; linear only)** — n = 730, events 29 (below 30; fitted with Firth as the plan specifies): OR per 10 minutes 1.14 (1.04–1.23), P 0.006 (profile-likelihood CI).

##### Table S5.3f. Absolute risk and potential impact for hard outcomes — *if the association were causal*

Reference patients A (55 years, male, ASA 1–2, laparoscopic colorectal, median duration, no comorbidities) and B (75 years, male, ASA 3, open pancreatic, 75th-percentile duration, hypertension and diabetes); spline models with all primary-model covariates.

#### Non-home discharge (pre-specified secondary-outcome classification; survivors)

| Reference patient | Case duration (min) | MAP < 65 (min) | Predicted probability (95% CI) | Risk difference vs 0 min, percentage points (95% CI) |
| --- | --- | --- | --- | --- |
| A | 342 | 0 | 0.5% (0.1–2.5) | — |
| A | 342 | 15 | 0.9% (0.2–4.0) | 0.4 (-0.3 to 1.0) |
| A | 342 | 30 | 1.4% (0.3–6.2) | 0.8 (-0.6 to 2.3) |
| A | 342 | 60 | 2.1% (0.4–9.6) | 1.5 (-1.1 to 4.2) |
| B | 495 | 0 | 2.6% (0.6–10.1) | — |
| B | 495 | 15 | 4.5% (1.3–14.7) | 1.9 (-0.6 to 4.3) |
| B | 495 | 30 | 6.6% (2.0–20.3) | 4.0 (-1.2 to 9.2) |
| B | 495 | 60 | 9.8% (3.1–27.1) | 7.2 (-1.3 to 15.6) |

Bootstrap refits that failed under the plan's fitting rules (the failure and stability rules of the registered plans; excluded): 77 of 2000 (3.8%). Supplementary interval (added after the permuted dry run, before any real-outcome run): all refits that converged, failures 0 of 2000 — the target is the cohort-average predicted risk, which separation in a sparse covariate group does not distort.

| Scenario | Expected proportion (95% CI) | Absolute difference, percentage points (95% CI) | Potential impact fraction (95% CI) | Supplementary 95% CI, all converged refits: absolute difference; PIF |
| --- | --- | --- | --- | --- |
| Observed (model-fitted) | 8.8% (6.7–10.8) | — | — | — |
| Capped at 15 min (engine-based exposure scenario) | 6.6% (4.7–8.8) | 2.1 (0.9 to 3.5) | 24.5% (11.0–39.0) | 0.9 to 3.5; 10.9–39.0% |
| Capped at 30 min | 7.5% (5.6–9.7) | 1.2 (0.3 to 2.2) | 14.2% (3.6–25.3) | 0.3 to 2.2; 3.4–25.3% |
| Each episode truncated at 5 min | 8.0% (6.0–10.0) | 0.8 (0.3 to 1.3) | 9.1% (3.5–15.5) | 0.3 to 1.3; 3.4–15.5% |

#### Composite (H4)

| Reference patient | Case duration (min) | MAP < 65 (min) | Predicted probability (95% CI) | Risk difference vs 0 min, percentage points (95% CI) |
| --- | --- | --- | --- | --- |
| A | 342 | 0 | 4.8% (2.2–10.3) | — |
| A | 342 | 15 | 7.4% (3.5–14.8) | 2.6 (0.1 to 5.1) |
| A | 342 | 30 | 9.9% (4.6–20.1) | 5.1 (0.1 to 10.2) |
| A | 342 | 60 | 12.7% (5.8–25.8) | 7.9 (0.4 to 15.5) |
| B | 495 | 0 | 9.5% (3.7–22.1) | — |
| B | 495 | 15 | 14.3% (6.4–28.9) | 4.8 (0.7 to 8.9) |
| B | 495 | 30 | 18.7% (8.8–35.6) | 9.2 (1.3 to 17.1) |
| B | 495 | 60 | 23.4% (11.5–41.6) | 13.9 (3.4 to 24.3) |

Bootstrap refits that failed under the plan's fitting rules (the failure and stability rules of the registered plans; excluded): 6 of 2000 (0.3%). Supplementary interval (added after the permuted dry run, before any real-outcome run): all refits that converged, failures 0 of 2000 — the target is the cohort-average predicted risk, which separation in a sparse covariate group does not distort.

| Scenario | Expected proportion (95% CI) | Absolute difference, percentage points (95% CI) | Potential impact fraction (95% CI) | Supplementary 95% CI, all converged refits: absolute difference; PIF |
| --- | --- | --- | --- | --- |
| Observed (model-fitted) | 17.5% (14.7–20.3) | — | — | — |
| Capped at 15 min (engine-based exposure scenario) | 14.8% (12.0–17.8) | 2.7 (1.0 to 4.4) | 15.4% (6.1–24.8) | 1.0 to 4.4; 6.1–24.9% |
| Capped at 30 min | 16.3% (13.4–19.3) | 1.2 (0.1 to 2.3) | 7.0% (0.8–13.2) | 0.1 to 2.3; 0.8–13.3% |
| Each episode truncated at 5 min | 16.6% (13.8–19.4) | 0.9 (0.3 to 1.5) | 5.1% (1.7–8.9) | 0.3 to 1.5; 1.7–8.9% |

These figures assume a causal association fully explained by hypotension; they are not estimates of the effect of any intervention.

#### A12.14 S5.4 Exploratory set 3: which minutes, and the shape of the dose-response

*Moved from Supplementary Digital Content (S1–S12), section S5.4 (draft v8).*

Where a reading of the results was recorded before the analysis (Tables S5.4a and S5.4f), it is given under the table; these readings guided interpretation but were not decision rules.

**Table S5.4a. Decomposition of cumulative MAP < 65 minutes (primary outcome; MOVER, n = 730)**

Cohort totals: A untreated 46.4%, B before first treatment 22.5%, C after first treatment 31.2% of all MAP < 65 minutes; D (first 30 min after anesthesia start, overlaps A–C) 7.5%.

| Term | OR per 10 minutes (95% CI) | P |
| --- | --- | --- |
| Model 1: cumulative minutes | 1.10 (1.04–1.17) | <0.001 |
| Model 2: A, untreated and self-resolving | 1.07 (0.95–1.21) | 0.236 |
| Model 2: B, before first treatment | 1.12 (0.87–1.45) | 0.384 |

| Term | OR per 10 minutes (95% CI) | P |
| --- | --- | --- |
| Model 2: C, persisting after first treatment | 1.13 (0.92–1.40) | 0.244 |
| Model 3: D, induction period | 0.86 (0.53–1.40) | 0.542 |
| Model 3: outside the induction period | 1.11 (1.05–1.17) | <0.001 |

Model 2 vs model 1 (likelihood ratio, 2 df): $\chi^2 = 0.23$, $P = 0.891$; B = C (Wald): $P = 0.961$; model 3, D = non-induction (Wald): $P = 0.314$.

Pre-specified reading (not a decision rule): if B is largest, the minutes that could have been treated but were not; if C is largest, hypotension refractory to vasopressors, more like a marker of severity; if A is largest or all are similar, the decomposition adds no information.

### Table S5.4b. Speed of treatment (cases with at least one episode ≥3 min)

| Model | n | Events | Speed OR (95% CI) | P | Exposure OR per 10 min, with speed | Exposure OR per 10 min, same subset without speed |
| --- | --- | --- | --- | --- | --- | --- |
| Median time to first treatment (treated episodes ≥3 min), per 5 min | 407 | 111 | 1.28 (0.84–1.95) | 0.256 | 1.12 (1.04–1.19) | 1.13 (1.05–1.20) |
| Share of episodes ≥3 min treated within 5 min, per 25 percentage points | 502 | 135 | 1.04 (0.89–1.21) | 0.659 | 1.13 (1.06–1.20) | 1.12 (1.06–1.19) |

##### Speed of treatment by markers of severity (exposure and covariates only)

| Characteristic | Category | n | Median time to first treatment, min (IQR) | Treated within 5 min, % of episodes ≥3 min, median (IQR) |
| --- | --- | --- | --- | --- |
| ASA | ≤2 | 71 | 1.5 (0.0–3.0) | 50 (0–100) |
| ASA | ≥3 | 431 | 2.0 (0.0–3.0) | 50 (9–94) |
| Age | <75 | 392 | 1.5 (0.0–3.0) | 50 (0–92) |
| Age | ≥75 | 110 | 2.0 (1.0–3.0) | 54 (25–100) |
| Procedure | Colorectal | 264 | 1.0 (0.0–3.0) | 50 (0–100) |
| Procedure | Gastric | masked | 0.5 (-0.2–4.5) | 50 (0–100) |
| Procedure | Hepatobiliary | <11 | — | — |
| Procedure | Esophageal | 35 | 2.0 (1.0–3.0) | 50 (0–71) |
| Procedure | Pancreatic | 162 | 2.0 (1.0–3.0) | 40 (19–67) |
| Arterial line | No | 252 | 1.0 (0.0–3.0) | 50 (0–100) |
| Arterial line | Yes | 250 | 2.0 (1.0–3.0) | 40 (13–67) |

—: medians were not computed for groups with fewer than 11 cases in the original analysis.

##### Table S5.4c. Postoperative hypotension (2–24 h after leaving the operating room; location not verified; MAP < 65 or SBP < 90)

Cases with postoperative readings: 719; postoperative readings 8,233, of which hypotensive 1,032 (12.5%); cases with any hypotensive reading 212 (29.5%). Patient location was not verified.

| Model | n | Events | Intraoperative OR per 10 min (95% CI) | Postoperative hypotension OR (95% CI) | P (postoperative) |
| --- | --- | --- | --- | --- | --- |
| Intraoperative minutes only (same subset) | 719 | 183 | 1.10 (1.04–1.17) | — | — |
| Intraoperative minutes + any postoperative hypotension | 719 | 183 | 1.09 (1.03–1.16) | 1.26 (0.82–1.95) | 0.290 |

#### Table S5.4d. Blood loss, fluids and vasopressor doses (each added to the primary model separately)

| Variable | n | Events | Scale | Variable OR (95% CI) | P | Exposure OR per 10 min, without | Exposure OR per 10 min, with |
|---|---|---|---|---|---|---|---|
| log(QBL + 1), per 1 log-unit | 493 | 132 | per 1 | 1.25 (0.95–1.65) | 0.110 | 1.10 (1.03–1.18) | 1.10 (1.03–1.18) |
| Fluid entries labeled volume, per case hour (units not recorded) | 690 | masked | per IQR (145) | 1.05 (0.80–1.38) | 0.706 | 1.10 (1.04–1.17) | 1.10 (1.04–1.17) |
| Urine output per case hour (mL/h) | 683 | 170 | per IQR (46.1) | 1.08 (0.87–1.34) | 0.493 | 1.08 (1.02–1.15) | 1.08 (1.02–1.15) |
| Phenylephrine dose per case hour (mcg/h) | 730 | 183 | per IQR (106) | 1.09 (1.03–1.16) | 0.005 | 1.10 (1.04–1.17) | 1.08 (1.02–1.14) |
| Ephedrine dose per case hour (mg/h) | 730 | 183 | per IQR (2.57) | 1.35 (1.14–1.60) | <0.001 | 1.10 (1.04–1.17) | 1.08 (1.02–1.14) |

Fluids and urine: sums of the records within the operating-room window (cases with records only); vasopressor doses: boluses plus integrated infusion rates (0 if not given; all 730 cases).

#### Table S5.4e. Effect modification (primary outcome; linear exposure × modifier)

| Modifier | Main effect | n (no / yes) | OR per 10 min, modifier = no | OR per 10 min, modifier = yes | Interaction P |
|---|---|---|---|---|---|
| ASA ≥3 | already in covariates | 114 / 616 | 1.29 (0.90–1.84) | 1.10 (1.04–1.16) | 0.383 |
| Age ≥75 | added | 574 / 156 | 1.11 (1.04–1.18) | 1.09 (0.99–1.20) | 0.740 |
| Open (vs laparoscopic or robotic) | already in covariates | 524 / 206 | 1.06 (0.98–1.15) | 1.13 (1.05–1.22) | 0.209 |
| Arterial line | added | 410 / 320 | 1.14 (0.98–1.33) | 1.09 (1.03–1.16) | 0.601 |

#### Table S5.4f. Three-segment piecewise-linear model (OR per 10 minutes within each segment)

**Primary outcome, MOVER** — n = 730, events 183; linear OR per 10 min 1.10 (1.04–1.17)

| Breakpoints | Segment 1 | Segment 2 | Segment 3 | Equal slopes (LR, 2 df) P | Segment 3 − segment 1 (Wald) P | AIC difference vs linear |
|---|---|---|---|---|---|---|
| 15/30 (main) | 1.18 (0.75–1.86) | 0.89 (0.55–1.44) | 1.13 (1.04–1.22) | 0.646 | 0.833 | +3.13 |
| 10/30 | 1.26 (0.66–2.40) | 0.94 (0.67–1.33) | 1.12 (1.04–1.21) | 0.657 | 0.735 | +3.16 |
| 15/45 | 1.13 (0.74–1.73) | 1.01 (0.79–1.29) | 1.13 (1.04–1.23) | 0.722 | 0.980 | +3.35 |
| 20/40 | 1.11 (0.79–1.56) | 0.97 (0.67–1.42) | 1.13 (1.04–1.23) | 0.709 | 0.916 | +3.31 |

**Primary outcome, VitalDB** — n = 1,326, events 339; linear OR per 10 min 1.05 (0.98–1.12)

| Breakpoints | Segment 1 | Segment 2 | Segment 3 | Equal slopes (LR, 2 df) P | Segment 3 − segment 1 (Wald) P | AIC difference vs linear |
|---|---|---|---|---|---|---|
| 15/30 (main) | 0.93 (0.68–1.27) | 1.16 (0.83–1.61) | 1.04 (0.94–1.16) | 0.740 | 0.484 | +3.40 |
| 10/30 | 0.87 (0.55–1.35) | 1.12 (0.88–1.42) | 1.04 (0.94–1.16) | 0.697 | 0.409 | +3.28 |
| 15/45 | 0.92 (0.69–1.23) | 1.14 (0.95–1.37) | 1.01 (0.89–1.16) | 0.588 | 0.541 | +2.94 |
| 20/40 | 0.97 (0.77–1.22) | 1.15 (0.87–1.52) | 1.03 (0.91–1.17) | 0.757 | 0.644 | +3.44 |

**Non-home discharge (H3), MOVER** — n = 720–729, events 64; linear OR per 10 min 1.12 (1.05–1.20)

| Breakpoints | Segment 1 | Segment 2 | Segment 3 | Equal slopes (LR, 2 df) P | Segment 3 − segment 1 (Wald) P | AIC difference vs linear |
|---|---|---|---|---|---|---|
| 15/30 (main) | 0.87 (0.39–1.94) | 2.40 (1.14–5.06) | 1.06 (0.98–1.16) | 0.064 | 0.621 | -1.50 |
| 10/30 | 0.73 (0.24–2.27) | 1.96 (1.15–3.34) | 1.07 (0.98–1.16) | 0.079 | 0.513 | -1.07 |
| 15/45 | 1.11 (0.54–2.27) | 1.45 (1.01–2.08) | 1.06 (0.97–1.16) | 0.184 | 0.908 | +0.62 |
| 20/40 | 1.17 (0.65–2.09) | 1.61 (0.92–2.82) | 1.06 (0.98–1.16) | 0.162 | 0.753 | +0.36 |

**Composite (H4), MOVER** — n = 730, events 128; linear OR per 10 min 1.08 (1.02–1.14)

| Breakpoints | Segment 1 | Segment 2 | Segment 3 | Equal slopes (LR, 2 df) P | Segment 3 − segment 1 (Wald) P | AIC difference vs linear |
|---|---|---|---|---|---|---|
| 15/30 (main) | 1.13 (0.66–1.91) | 1.60 (0.96–2.66) | 1.03 (0.96–1.11) | 0.089 | 0.742 | -0.83 |
| 10/30 | 1.19 (0.56–2.54) | 1.42 (0.99–2.05) | 1.03 (0.97–1.11) | 0.111 | 0.714 | -0.40 |
| 15/45 | 1.22 (0.75–1.97) | 1.28 (0.99–1.66) | 1.02 (0.95–1.10) | 0.106 | 0.482 | -0.48 |
| 20/40 | 1.16 (0.78–1.71) | 1.45 (0.97–2.15) | 1.02 (0.95–1.10) | 0.074 | 0.523 | -1.20 |

Segments: 0 to k1 minutes, k1 to k2 minutes, and beyond k2 minutes (e.g. 40 minutes at 15/30 = 15 + 15 + 10). Pre-specified reading: segment 3 clearly above segment 1, in the same direction for the primary outcome, H3 and H4, supports the "risk concentrated in prolonged hypotension" line; otherwise it is not supported.

#### A12.15 S5.5 Post hoc set 4: continuous minutes versus threshold indicators

*Moved from Supplementary Digital Content (S1–S12), section S5.5 (draft v8).*

Plan tag u24c-plan-r1; frozen u24c-prereal-freeze; results u24c-real-r1 (21 October 2026). Models (all with the primary-model covariates; VitalDB with the Module B full model): (1) cumulative MAP < 65 minutes, linear per 10 minutes; (2) ≥15 minutes (the ePreop31 duration boundary; an approximation to BP-03); (3) ≥30 minutes; (4) linear plus ≥15 minutes. ΔAIC = AIC − AIC of model 1 (negative = better fit than the linear model). Pre-specified reading (not a decision rule): $|\Delta AIC| \geq 2$ is a distinguishable difference; a non-significant binary term in model 4 with no AIC gain was read as no evidence of additional information from the 15-minute indicator beyond continuous minutes; it does not establish equivalence or validate a quality measure. **Table S5.5a. Primary outcome, MOVER**

n = 730; events 183; cases with ≥15 minutes 284, ≥30 minutes 171.

| Model | AIC | ΔAIC vs model 1 | OR (95% CI) | P |
|---|---|---|---|---|
| 1 Linear (per 10 min) | 713.68 | +0.00 | per 10 min: 1.10 (1.04–1.17) | per 10 min: <0.001 |
| 2 ≥15 min (≈ BP-03 failure) | 724.24 | +10.56 | ≥15 min: 1.27 (0.83–1.94) | ≥15 min: 0.263 |
| 3 ≥30 min | 723.72 | +10.04 | ≥30 min: 1.39 (0.85–2.27) | ≥30 min: 0.183 |
| 4 Linear + ≥15 min | 715.05 | +1.37 | per 10 min: 1.12 (1.04–1.20); ≥15 min: 0.81 (0.49–1.36) | per 10 min: 0.001; ≥15 min: 0.431 |

Model 4 vs model 1 (likelihood ratio, 1 df): $\chi^2 = 0.63$, $P = 0.428$.

**Table S5.5b. Primary outcome, VitalDB**

n = 1,326; events 339; cases with ≥15 minutes 495, ≥30 minutes 204.

| Model | AIC | ΔAIC vs model 1 | OR (95% CI) | P |
|---|---|---|---|---|
| 1 Linear (per 10 min) | 1396.38 | +0.00 | per 10 min: 1.05 (0.98–1.12) | per 10 min: 0.154 |
| 2 ≥15 min (≈ BP-03 failure) | 1397.71 | +1.33 | ≥15 min: 1.13 (0.85–1.50) | ≥15 min: 0.401 |
| 3 ≥30 min | 1397.85 | +1.47 | ≥30 min: 1.15 (0.80–1.64) | ≥30 min: 0.449 |
| 4 Linear + ≥15 min | 1398.37 | +1.99 | per 10 min: 1.05 (0.97–1.14); ≥15 min: 0.98 (0.68–1.42) | per 10 min: 0.249; ≥15 min: 0.931 |

Model 4 vs model 1 (likelihood ratio, 1 df): $\chi^2 = 0.01$, P = 0.931.

**Table S5.5c. Non-home discharge (pre-specified secondary-outcome classification; survivors), MOVER**

n = 720–729; events 64; cases with ≥15 minutes [masked], ≥30 minutes [masked].

| Model | AIC | ΔAIC vs model 1 | OR (95% CI) | P |
| --- | --- | --- | --- | --- |
| 1 Linear (per 10 min) | 379.54 | +0.00 | per 10 min: 1.12 (1.05–1.20) | per 10 min: <0.001 |
| 2 ≥15 min (≈ BP-03 failure) | 382.52 | +2.98 | ≥15 min: 2.52 (1.32–4.84) | ≥15 min: 0.005 |
| 3 ≥30 min | 377.63 | -1.91 | ≥30 min: 3.58 (1.77–7.25) | ≥30 min: <0.001 |
| 4 Linear + ≥15 min | 379.44 | -0.10 | per 10 min: 1.09 (1.01–1.18); ≥15 min: 1.74 (0.83–3.66) | per 10 min: 0.021; ≥15 min: 0.144 |

Model 4 vs model 1 (likelihood ratio, 1 df): $\chi^2 = 2.10$, P = 0.147.

**Table S5.5d. Composite (death, reoperation, AKI stage ≥2 or non-home discharge), MOVER**

n = 730; events 128; cases with ≥15 minutes 284, ≥30 minutes 171.

| Model | AIC | ΔAIC vs model 1 | OR (95% CI) | P |
| --- | --- | --- | --- | --- |
| 1 Linear (per 10 min) | 640.00 | +0.00 | per 10 min: 1.08 (1.02–1.14) | per 10 min: 0.005 |
| 2 ≥15 min (≈ BP-03 failure) | 641.64 | +1.64 | ≥15 min: 1.77 (1.12–2.80) | ≥15 min: 0.014 |
| 3 ≥30 min | 635.42 | -4.58 | ≥30 min: 2.50 (1.49–4.17) | ≥30 min: <0.001 |
| 4 Linear + ≥15 min | 640.48 | +0.48 | per 10 min: 1.06 (0.99–1.13); ≥15 min: 1.40 (0.82–2.39) | per 10 min: 0.073; ≥15 min: 0.215 |

Model 4 vs model 1 (likelihood ratio, 1 df): $\chi^2 = 1.52$, P = 0.218.

#### A12.16 S8.10 Appendix A of the registered protocol: population C

*Moved from Supplementary Digital Content (S1–S12), section S8.10 (draft v8).*

*Reproduced from Appendix A of the registered protocol version 3.0 (osf.io/u49w2; repository file public code repository: protocol/appendix/Appendix_A.md, MD5 4b5116cb5428d18b4c1a107ff313c84d). Section headings are two levels lower here. Chinese code labels and comments in the code excerpts are given in English, as in S8.1–*

*S8.6, and the code labels in the table are given as the group names of Table 1; the code in the repository uses the original labels. Everything else is verbatim.*

Generated by public code repository: `R/U28_appendix.R` from the code and data of tag `c0b-exposure-r3` (the population-definition scripts public code repository: `R/UC0_lib.R`, `R/UC0b_lib.R`, `R/UC0b2_lib.R`, `R/UC0b3_lib.R` and `R/UC0b3_exposure.R` are unchanged since that tag). Exposure-side information only; no outcome was read. Counts are exact. [In this file, MOVER counts of 1 to 10 are shown as <11 (see the opening of this file); the registered appendix (osf.io/u49w2) and the repository file are unchanged, and the MD5 value above refers to the repository file.] Group labels in the code are in Chinese; English labels are given in the tables.

##### *A.1 Procedure-name rules*

Gastrointestinal procedures follow the R0 name rules without the cancer criterion; urological, gynaecological and other procedures follow the C0b rules. Matching is case-insensitive (names are upper-cased, or lower-cased for the R0 patterns); `UC0B_W()` matches whole words.

public code repository: `R/UC0_lib.R`, lines 14–23 (verbatim):

```
  14 | UC0_PROC_GROUPS <- list(
  15 |   "Oesophageal" = "esophagectomy|esophagogastrectomy|ivor lewis|mckeown",
  16 |   "Gastric"   = "gastrectomy",
  17 |   "Pancreatic" = "pancreaticoduodenectomy|whipple|pancreatectomy",
  18 |   "Hepatobiliary" = "hepatectomy|hepatic lobectomy|liver resection|radical cholecystectomy|bile duct excision",
  19 |   "Colorectal" = "colectomy|sigmoidectomy|low anterior|abdominoperineal|proctectomy|proctocolectomy|rectal resection|resection, (colon|rectum|rectosigmoid)"
  20 | )
  21 | UC0_PROC_EXCL <- "sleeve|bariatric|gastric bypass|roux-en-y gastric|closure, (ileostomy|colostomy)|takedown"
```

```r
  22 | UC0_BARIATRIC <- "\\b(SLEEVE|BYPASS|BARIATRIC|ROUX-EN-Y GASTRIC)\\b"
  23 | UC0_TRANSPLANT <- "\\b(TRANSPLANT[A-Z]*|DONOR|PROCUREMENT)\\b"
```

public code repository: `R/UC0b_lib.R`, lines 13–13 (verbatim):

```r
  13 | UC0B_W <- function(...) paste0("\\b(", paste(c(...), collapse = "|"), ")\\b")
```

public code repository: `R/UC0b2_lib.R`, lines 7–7 (verbatim):

```r
   7 | uc0b2_prostatectomy <- function(P) grepl(UC0B_W("PROSTATECTOMY"), P, perl = TRUE) & !grepl(UC0B_W("TRANSURETHRAL", "SIMPLE"), P, perl = TRUE)
```

public code repository: `R/UC0b3_lib.R`, lines 10–38 (verbatim):

```r
  10 | uc0b3_prostatectomy <- function(P) uc0b2_prostatectomy(P) & !(grepl(UC0B_W("SUPRAPUBIC"), P, perl = TRUE) & !grepl(UC0B_W("RADICAL"), P, perl = TRUE))
  11 | uc0b3_category <- function(P, pn) {
  12 |   gi <- rep(NA_character_, length(P))
  13 |   for (g in names(UC0_PROC_GROUPS)) gi[is.na(gi) & grepl(UC0_PROC_GROUPS[[g]], pn) & !grepl(UC0_PROC_EXCL, pn)] <- g
  14 |   uro <- grepl(UC0B_W("CYSTECTOMY", "NEPHRECTOMY", "NEPHROURETERECTOMY"), P, perl = TRUE) | uc0b3_prostatectomy(P)          # r3: rule for prostatectomy
  15 |   gyn <- (grepl(UC0B_W("HYSTERECTOMY"), P, perl = TRUE) & grepl(UC0B_W("ABDOMINAL", "RADICAL"), P, perl = TRUE)) |
  16 |          (grepl(UC0B_W("EXENTERATION"), P, perl = TRUE) & grepl(UC0B_W("PELVIS", "PELVIC"), P, perl = TRUE)) | grepl(UC0B_W("CYTOREDUCTIVE", "DEBULKING"), P, perl = TRUE)
  17 |   oth <- (grepl(UC0B_W("RETROPERITONEAL"), P, perl = TRUE) & grepl(UC0B_W("RESECTION", "EXCISION"), P, perl = TRUE)) | grepl(UC0B_W("HIPEC"), P, perl = TRUE)
  18 |   big <- fifelse(!is.na(gi), "gastrointestinal", fifelse(uro, "u
```

```r
rological", fifelse(gyn, "gynaecological", fifelse(oth, "other", NA_character_))))
  list(big = big, sub = fifelse(!is.na(gi), gi, big))
}
uc0b3_candidates <- function(r0_mrns) {                  # same as uc0b2_candidates; only the classification function differs
  info <- unique(fread(find_file("patient_information"), select = UC0_INFO_COLS, colClasses = "character", na.strings = NA_STRINGS, showProgress = FALSE), by = "LOG_ID")
  P <- toupper(info$PRIMARY_PROCEDURE_NM); pn <- tolower(info$PRIMARY_PROCEDURE_NM)
  cg <- uc0b3_category(P, pn); info[, `:=`(big = cg$big, proc_group = cg$sub)]
  info[, `:=`(age = suppressWarnings(as.numeric(BIRTH_DATE)), bariatric = grepl(UC0_BARIATRIC, P, perl = TRUE),
              transplant = grepl("\\bTRANSPLANT[A-Z]*\\b|\\bPROCUREMENT\\b", P, perl = TRUE), donor = grepl("\\bDONOR\\b", P, perl = TRUE))]
  g <- info[!is.na(big)]
  flow <- data.table(step = "Major abdominopelvic operations (gastrointestinal: name rules of R0; urological, gynaecological, other: name rules of C0b; prostatectomy: r3 rule)", operations = nrow(g), patients = uniqueN(g$MRN))
  st <- function(x, lab) { flow <<- rbind(flow, data.table(step = lab, operations = nrow(x), patients = uniqueN(x$MRN))); x }
  g <- st(g[!MRN %in% r0_mrns], "Excluding patients of the R0 cohort (by MRN)")
  g <- st(g[bariatric == FALSE], "Excluding bariatric surgery")
  g <- st(g[transplant == FALSE], "Excluding transplant surgery (TRANSPLANT…, PROCUREMENT)")
  g <- st(g[donor == FALSE], "Excluding living-donor surgery (DONOR)")
```

```r
  34 |   g <- st(g[!PATIENT_CLASS_NM %in% "Hospital Outpatient Surgery"], "Excluding outpatient surgery (Hospital Outpatient Surgery)")
  35 |   g <- st(g[(age >= 18) %in% TRUE], "Age ≥18 years")
  36 |   list(d = g, flow = flow)
  37 | }
  38 | # 8 procedure groups (fixed; no longer merged by number of operations). Urological in the order cystectomy → nephrectomy → prostatectomy; in gynaecological, exenteration and cytoreduction before hysterectomy; "other" (retroperitoneal resection, HIPEC) goes to exenteration/cytoreduction/HIPEC
```

The remaining steps of public code repository: `R/UC0b3_exposure.R` keep operations with adequate intraoperative blood-pressure data (at least 10 readings and coverage of at least 50% of the case; R0 rule), exclude patients with a dialysis or end-stage kidney disease diagnosis, and keep the first eligible operation per patient (1,776 → 1,733 → 1,690 operations).

##### *A.2 Eight groups and four broad groups*

public code repository: `R/UC0b3_lib.R`, lines 39–46 (verbatim):

```r
  39 | G8 <- c("Colorectal", "Upper gastrointestinal", "Hepatopancreatobiliary", "Cystectomy", "Nephrectomy or nephroureterectomy", "Prostatectomy", "Hysterectomy", "Exenteration, cytoreduction or HIPEC")
  40 | uc0b3_group8 <- function(P, proc_group, big) {
  41 |   fcase(proc_group == "Colorectal", G8[1], proc_group %in% c("Gastric", "Oesophageal"), G8[2], proc_group %in% c("Pancreatic", "Hepatobiliary"), G8[3],
  42 |         big == "urological" & grepl(UC0B_W("CYSTECTOMY"), P, perl = TRUE), G8[4], big == "urological" & grepl(UC0B_W("NEPHRECTOMY", "NEPHROURETERECTOMY"), P, perl = TRUE), G8[5],
  43 |         big == "urological" & uc0b3_prostatectomy(P), G8[6], big == "gynaecological" & grepl(UC0B_W("EXENTERATION", "CYTOREDUCTIVE", "DEBULKING"), P, perl = TRUE), G8[8],
  44 |         big == "gynaecological" & grepl(UC0B_W("HYSTERECTOMY"),
```

```
P, perl = TRUE), G8[7], big == "other", G8[8], default = "unassigned")
}
# "Any malignancy" r3: matching rules as in R/UC0b_lib.R; exclus
ion words hypertens and increased cancer syndrome added
```

| group (code label) | eight groups | four broad groups | operations |
| --- | --- | --- | --- |
| Colorectal | colorectal | gastrointestinal | 413 |
| Upper gastrointestinal | upper gastrointestinal | gastrointestinal | 45 |
| Hepatopancreatobiliary | hepatopancreatobiliary | gastrointestinal | 119 |
| Cystectomy | cystectomy | urological | 57 |
| Nephrectomy or nephroureterectomy | nephrectomy or nephroureterectomy | urological | 341 |
| Prostatectomy | prostatectomy | urological | 79 |
| Hysterectomy | hysterectomy | hysterectomy | 413 |
| Exenteration, cytoreduction or HIPEC | exenteration, cytoreduction or HIPEC | exenteration, cytoreduction or HIPEC | 223 |

Four broad groups: gastrointestinal 577; urological 477; hysterectomy 413; exenteration, cytoreduction or HIPEC 223.

##### *A.3 Matched procedure names (index operations of population C)*

63 distinct names, 1,690 operations.

| group | procedure name | operations |
| --- | --- | --- |
| colorectal | COLECTOMY, SIGMOID, LAPAROSCOPY-ASSISTED | 107 |
| colorectal | ILEOCOLECTOMY, LAPAROSCOPIC ASSISTED | 45 |
| colorectal | PROCTOCOLECTOMY, TOTAL, LAPAROSCOPIC, ROBOT-ASSISTED | 39 |
| colorectal | COLECTOMY, PARTIAL, LAPAROSCOPIC, WITH END COLOSTOMY CREATION | 36 |
| colorectal | COLECTOMY, RIGHT, PARTIAL, LAPAROSCOPIC, WITH TERMINAL ILEUM REMOVAL AND ILEOCOLOSTOMY | 27 |
| colorectal | COLECTOMY, TOTAL, ABDOMINAL, WITH ILEOSTOMY OR ILEOPROCTOSTOMY CREATION, WITHOUT PROCTECTOMY | 23 |
| colorectal | COLECTOMY | 21 |
| colorectal | COLECTOMY, LEFT, LAPAROSCOPY-ASSISTED | 21 |
| colorectal | COLECTOMY, ABDOMINAL, TOTAL, WITH ILEOSTOMY OR ILEOPROCTOSTOMY | 16 |
| colorectal | HEMICOLECTOMY, RIGHT, LAPAROSCOPIC | 16 |
| colorectal | RESECTION, RECTUM, LOW ANTERIOR, ROBOT-ASSISTED | 16 |
| colorectal | RESECTION, RECTUM, LOW ANTERIOR, LAPAROSCOPIC | <11 |
| colorectal | COLECTOMY, RIGHT, LAPAROSCOPIC | <11 |
| colorectal | PROCTOCOLECTOMY, TOTAL, LAPAROSCOPY- | <11 |

| group | procedure name | operations |
| --- | --- | --- |
| | ASSISTED | |
| colorectal | COLECTOMY, SUBTOTAL, LAPAROSCOPIC-ASSISTED | <11 |
| colorectal | HEMICOLECTOMY, LEFT | <11 |
| colorectal | PROCTOCOLECTOMY | <11 |
| colorectal | RESECTION, ABDOMINOPERINEAL, ROBOT-ASSISTED | <11 |
| colorectal | RESECTION, RECTUM, LOW ANTERIOR | <11 |
| colorectal | HEMICOLECTOMY, RIGHT | <11 |
| upper gastrointestinal | GASTRECTOMY, PARTIAL, LAPAROSCOPIC | 28 |
| upper gastrointestinal | GASTRECTOMY, SUBTOTAL, LAPAROSCOPIC | <11 |
| upper gastrointestinal | GASTRECTOMY, LAPAROSCOPIC | <11 |
| upper gastrointestinal | ESOPHAGECTOMY, PARTIAL, LAPAROSCOPIC | <11 |
| upper gastrointestinal | ESOPHAGECTOMY | <11 |
| upper gastrointestinal | GASTRECTOMY, TOTAL | <11 |
| hepatopancreatobiliary | PANCREATECTOMY, DISTAL, SUBTOTAL, WITH SPLENECTOMY | 39 |
| hepatopancreatobiliary | WHIPPLE PROCEDURE, LAPAROSCOPIC | 33 |
| hepatopancreatobiliary | WHIPPLE PROCEDURE | 19 |
| hepatopancreatobiliary | LAPAROSCOPY, DIAGNOSTIC, WITH EXPLORATORY LAPAROTOMY AND LIVER RESECTION | 14 |
| hepatopancreatobiliary | LAPAROSCOPY, EXPLORATORY, WITH LIVER RESECTION | <11 |
| hepatopancreatobiliary | PANCREATECTOMY, LAPAROSCOPIC | <11 |
| hepatopancreatobiliary | PANCREATECTOMY, OPEN | <11 |
| cystectomy | CYSTECTOMY | 37 |
| cystectomy | CYSTECTOMY, TOTAL, WITH ILEAL CONDUIT CONSTRUCTION | masked |
| cystectomy | CYSTECTOMY, LAPAROSCOPIC | <11 |
| nephrectomy or nephroureterectomy | NEPHRECTOMY, RADICAL, LAPAROSCOPIC | 71 |
| nephrectomy or nephroureterectomy | NEPHRECTOMY, PARTIAL, ROBOT-ASSISTED, LAPAROSCOPIC | 61 |
| nephrectomy or nephroureterectomy | NEPHRECTOMY, LAPAROSCOPIC | 52 |
| nephrectomy or nephroureterectomy | NEPHRECTOMY, RADICAL | 37 |
| nephrectomy or nephroureterectomy | NEPHROURETERECTOMY, LAPAROSCOPIC | 31 |
| nephrectomy or nephroureterectomy | NEPHRECTOMY, PARTIAL, LAPAROSCOPIC | 30 |
| nephrectomy or nephroureterectomy | NEPHRECTOMY | 26 |
| nephrectomy or nephroureterectomy | NEPHRECTOMY, PARTIAL, OPEN | 15 |
| nephrectomy or nephroureterectomy | NEPHROURETERECTOMY, LAPAROSCOPIC, ROBOT-ASSISTED | <11 |
| nephrectomy or nephroureterectomy | DA VINCI XI- NEPHRECTOMY, RADICAL, ROBOT-ASSISTED | <11 |
| nephrectomy or nephroureterectomy | NEPHRECTOMY, LAPAROSCOPIC, WITH TOTAL URETERECTOMY | <11 |

| group | procedure name | operations |
| --- | --- | --- |
| nephrectomy or nephroureterectomy | NEPHRECTOMY, LAPAROSCOPIC, WITH RETROPERITONEAL LYMPHADENECTOMY | <11 |
| prostatectomy | DA VINCI XI- PROSTATECTOMY, RADICAL, ROBOT-ASSISTED | 36 |
| prostatectomy | PROSTATECTOMY, ROBOT-ASSISTED | 33 |
| prostatectomy | DA VINCI SI- PROSTATECTOMY, RADICAL, ROBOT-ASSISTED | <11 |
| prostatectomy | PROSTATECTOMY, RADICAL | <11 |
| hysterectomy | HYSTERECTOMY, TOTAL, ABDOMINAL, ROBOT-ASSISTED, LAPAROSCOPIC, WITH BSO | 148 |
| hysterectomy | HYSTERECTOMY, TOTAL, ABDOMINAL | 130 |
| hysterectomy | HYSTERECTOMY, TOTAL ABDOMINAL, WITH BILATERAL SALPINGO-OOPHORECTOMY, WITH LYMPHADENECTOMY | 77 |
| hysterectomy | HYSTERECTOMY, TOTAL, ABDOMINAL, WITH BILATERAL SALPINGO-OOPHORECTOMY | 22 |
| hysterectomy | HYSTERECTOMY, RADICAL, WITH LYMPHADENECTOMY | 15 |
| hysterectomy | HYSTERECTOMY, ABDOMINAL, LAPAROSCOPIC | 12 |
| hysterectomy | HYSTERECTOMY, TOTAL, ABDOMINAL, RADICAL | <11 |
| hysterectomy | HYSTERECTOMY, TOTAL, ABDOMINAL, WITH BILATERAL SALPINGO-OOPHORECTOMY, WITH OMENTECTOMY AND LYMPHADENECTOMY | <11 |
| exenteration, cytoreduction or HIPEC | HYSTERECTOMY, TOTAL, ABDOMINAL, WITH BSO AND NEOPLASM DEBULKING | 161 |
| exenteration, cytoreduction or HIPEC | HIPEC - CHEMOTHERAPY, INTRAPERITONEAL, HYPERTHERMIC | 43 |
| exenteration, cytoreduction or HIPEC | EXENTERATION, PELVIS | 19 |

##### *A.4 Non-elective status*

Non-elective = D1 or D3. D1: an emergency-department vital-signs flowsheet record (FLO_NAME or FLO_DISPLAY_NAME matching `ED Vitals` or `ED Tech Vitals` as whole words) in the 24 hours before operating-room entry. D3: patient class Inpatient Admission with admission 0–24 hours before operating-room entry.

public code repository: `R/UC0b_extract.R`, lines 41–41 (verbatim):

```r
  41 |       x[, ed := LOG_ID %in% ids_c0 & (grepl("\\bED (TECH )?VITALS\\b", toupper(FLO_NAME), perl = TRUE) | grepl("\\bED (TECH )?VITALS\\b", toupper(FLO_DISPLAY_NAME), perl = TRUE))]
```

public code repository: `R/UC0b3_exposure.R`, lines 71–75 (verbatim):

```r
ed <- rbind(rd_parts("uc0b_ed_parts"), rd_parts("uc0b2_ed_parts"), fill = TRUE)[LOG_ID %in% d$LOG_ID]; ed[, t := parse_dt(RECORDED_TIME, "RECORDED_TIME")]
ed <- merge(unique(ed), d[, .(LOG_ID, in_or)], by = "LOG_ID")[!is.na(t) & !is.na(in_or) & t >= in_or - 86400 & t < in_or]
d[, `:=`(D1 = as.integer(LOG_ID %in% ed$LOG_ID), adm2or = as.numeric(difftime(in_or, adm, units = "hours")))]
d[, D3 := as.integer(PATIENT_CLASS_NM %in% "Inpatient Admission" & !is.na(adm2or) & adm2or >= 0 & adm2or <= 24)]
d[, nonelective := as.integer(D1 == 1 | D3 == 1)]
```

In population C: D1 36, D3 30, non-elective 48 of 1,690.

##### *A.5 Any malignancy*

public code repository: `R/UC0b_lib.R`, lines 42–44 (verbatim):

```r
  42 | UC0B_ANY_ICD <- "^1[4-9][0-9]|^20[0-8]|^C[0-8][0-9]|^C9[0-6]"
  43 | UC0B_ANY_NAME <- "malignant|carcinoma|cancer|sarcoma|lymphoma|leukemia|leukaemia|myeloma|melanoma|neoplasm debulking"
  44 | UC0B_ANY_EXCL <- "history of|family history|benign|in situ|uncertain|screening|carcinoma in situ"
```

public code repository: `R/UC0b3_lib.R`, lines 47–47 (verbatim):

```r
  47 | UC0B3_ANY_EXCL <- paste0(UC0B_ANY_EXCL, "|hypertens|increased cancer syndrome")
```

Any malignancy (r3 definition) is recorded for 830 of the 1,690 patients (from diagnoses of the index visit or any diagnosis record of the patient).

**The 40 most frequent matched diagnosis names, as reviewed** (revision r2 population, n = [masked], r2 definition; the same code as public code repository: `R/UC0b2_exposure.R`, lines 95–102; operations = index operations with the name in the index visit or any diagnosis record of the patient). After this review, r3 added the exclusion terms `hypertens` and `increased cancer syndrome`; names affected are marked.

| rank | diagnosis name | operations | excluded in r3 |
|---|---|---|---|
| 1 | endometrial cancer (cms-hcc) | 123 | no |
| 2 | prostate cancer (cms-hcc) | 96 | no |
| 3 | malignant neoplasm of ovary, unspecified laterality (cms-hcc) | 57 | no |
| 4 | renal cell carcinoma of right kidney (cms-hcc) | 57 | no |
| 5 | ovarian cancer (cms-hcc) | 53 | no |
| 6 | malignant neoplasm of trigone of urinary bladder (cms-hcc) | 43 | no |
| 7 | renal cell carcinoma of left kidney (cms-hcc) | 43 | no |
| 8 | bladder cancer (cms-hcc) | 28 | no |
| 9 | peritoneal carcinomatosis (cms-hcc) | 27 | no |
| 10 | malignant neoplasm of urinary bladder, unspecified site (cms-hcc) | 24 | no |
| 11 | endometrial adenocarcinoma (cms-hcc) | 23 | no |
| 12 | renal cell carcinoma, unspecified laterality (cms-hcc) | 21 | no |
| 13 | uterine cancer (cms-hcc) | 21 | no |
| 14 | cancer related pain | 20 | no |
| 15 | renal cell carcinoma (cms-hcc) | 20 | no |
| 16 | urothelial carcinoma (cms-hcc) | 18 | no |
| 17 | cervical cancer (cms-hcc) | 17 | no |
| 18 | malignant neoplasm of cervix, unspecified site (cms-hcc) | 16 | no |
| 19 | urothelial cancer (cms-hcc) | 16 | no |
| 20 | gynecologic malignancy (cms-hcc) | <11 | no |
| 21 | malignant neoplasm of both ovaries (cms-hcc) | <11 | no |
| 22 | renal pelvis transitional cell malignant neoplasm, left (cms-hcc) | <11 | no |
| 23 | carcinomatosis (cms-hcc) | <11 | no |
| 24 | malignant neoplasm of endocervix (cms-hcc) | <11 | no |
| 25 | endometrial carcinoma (cms-hcc) | <11 | no |
| 26 | endometrioid adenocarcinoma of uterus (cms-hcc) | <11 | no |
| 27 | malignant neoplasm of endometrium (cms-hcc) | <11 | no |
| 28 | malignant neoplasm of left ovary (cms-hcc) | <11 | no |
| 29 | neoplastic malignant related fatigue | <11 | no |
| 30 | adenocarcinoma (cms-hcc) | <11 | no |
| 31 | malignant gastrointestinal stromal tumor (gist) of stomach (cms-hcc) | <11 | no |
| 32 | malignant neoplasm of prostate (cms-hcc) | <11 | no |
| 33 | malignant neoplasm of uterus, unspecified site (cms-hcc) | <11 | no |
| 34 | renal cancer (cms-hcc) | <11 | no |
| 35 | renal pelvis transitional cell malignant neoplasm, right (cms-hcc) | <11 | no |
| 36 | cancer (cms-hcc) | <11 | no |
| 37 | cancer of kidney (cms-hcc) | <11 | no |
| 38 | leiomyosarcoma (cms-hcc) | <11 | no |
| 39 | malignant neoplasm of overlapping sites of cervix (cms-hcc) | <11 | no |
| 40 | malignant neoplasm of right ovary (cms-hcc) | <11 | no |

#### A12.17 S11.2 Post-registration checks (U29b; tag u29b-checks-r1)

*Moved from Supplementary Digital Content (S1–S12), section S11.2 (draft v8).*

Generated: 2026-10-23 23:30. Script public code repository: `R/U29b_checks.R`; no frozen file changed; counts are exact (manuscript convention; generated for U25c by public code repository: R/U25c_supp_u29bc_exact.R). [MOVER counts of 1 to 10 of patients or events are now shown as <11; see the opening of this file.]

##### *B1. Blood-pressure records not on whole minutes*

- "All records" = flowsheet rows from which a MAP can be obtained (`prep_bp_rows`, as in unit test M18); "valid after the step 1 screen" = additionally removing values outside 20–200 mmHg (record by record identical to the frozen code `m_readings_mover`; asserted in the script).
- Windows use exact timestamps and closed intervals (as in `m_points`); engine window = into and out of the operating room (anesthesia start and end when missing); specification window = start placed on a valid reading (`m_windows`), end on leaving the operating room (anesthesia end when missing).
- Sources: arterial = display name containing ART or A-line (the source rule of `prep_bp_rows`); manually entered cuff = among the remaining records, those with the display name "BP" or "MAP (mmHg)" (called manually entered cuff records in protocol §5 step 3); other = the remaining cuff records.
- "Not on whole minutes" = the seconds of the timestamp are not 0 (`t %% 60 != 0`).

| Population | Definition | Source | Cases | Records | All records under the definition |
| --- | --- | --- | --- | --- | --- |
| R0 | All records | Manually entered cuff | 51 | 496 | 438,004 |
| R0 | All records | Arterial | 1 | 20 | 420,526 |
| R0 | All records | Other | 0 | 0 | 114,400 |
| R0 | All records | Total | 51 | 516 | 972,930 |
| R0 | Within the engine window | Manually entered cuff | 0 | 0 | 255 |
| R0 | Within the engine window | Arterial | 0 | 0 | 283,522 |
| R0 | Within the engine window | Other | 0 | 0 | 81,204 |
| R0 | Within the engine window | Total | 0 | 0 | 364,981 |
| R0 | Within the specification window | Manually entered cuff | 0 | 0 | 255 |
| R0 | Within the specification window | Arterial | 0 | 0 | 283,257 |
| R0 | Within the specification window | Other | 0 | 0 | 81,204 |

| Population | Definition | Source | Cases | Records | All records under the definition |
| --- | --- | --- | --- | --- | --- |
| R0 | Within the specification window | Total | 0 | 0 | 364,716 |
| R0 | Valid after the step 1 screen and within the specification window | Manually entered cuff | 0 | 0 | 255 |
| R0 | Valid after the step 1 screen and within the specification window | Arterial | 0 | 0 | 280,731 |
| R0 | Valid after the step 1 screen and within the specification window | Other | 0 | 0 | 81,204 |
| R0 | Valid after the step 1 screen and within the specification window | Total | 0 | 0 | 362,190 |
| R0 | (Reference) valid after the step 1 screen, any time = definition of the frozen code's meta | Manually entered cuff | 51 | 496 | 437,971 |
| R0 | (Reference) valid after the step 1 screen, any time = definition of the frozen code's meta | Arterial | 1 | 20 | 416,809 |
| R0 | (Reference) valid after the step 1 screen, any time = definition of the frozen code's meta | Other | 0 | 0 | 114,400 |
| R0 | (Reference) valid after the step 1 screen, any time = definition of the frozen code's meta | Total | 51 | 516 | 969,180 |
| C | All records | Manually entered cuff | 104 | 961 | 606,214 |
| C | All records | Arterial | 0 | 0 | 574,244 |
| C | All records | Other | 0 | 0 | 242,962 |
| C | All records | Total | 104 | 961 | 1,423,420 |
| C | Within the engine window | Manually entered cuff | 0 | 0 | 623 |
| C | Within the engine window | Arterial | 0 | 0 | 425,594 |
| C | Within the engine window | Other | 0 | 0 | 195,934 |
| C | Within the engine window | Total | 0 | 0 | 622,151 |
| C | Within the specification window | Manually entered cuff | 0 | 0 | 621 |
| C | Within the specification window | Arterial | 0 | 0 | 425,040 |
| C | Within the specification window | Other | 0 | 0 | 195,920 |
| C | Within the specification window | Total | 0 | 0 | 621,581 |
| C | Valid after the step 1 screen and within the specification window | Manually entered cuff | 0 | 0 | 621 |
| C | Valid after the step 1 screen and within the specification window | Arterial | 0 | 0 | 420,522 |
| C | Valid after the step 1 screen and within the specification window | Other | 0 | 0 | 195,917 |
| C | Valid after the step 1 screen and within the specification window | Total | 0 | 0 | 617,060 |
| C | (Reference) valid after the step 1 screen, any time = definition of the frozen code's meta | Manually entered cuff | 104 | 961 | 606,149 |
| C | (Reference) valid after the step 1 | Arterial | 0 | 0 | 567,846 |

| Population | Definition | Source | Cases | Records | All records under the definition |
|---|---|---|---|---|---|
| | screen, any time = definition of the frozen code's meta | | | | |
| C | (Reference) valid after the step 1 screen, any time = definition of the frozen code's meta | Other | 0 | 0 | 242,957 |
| C | (Reference) valid after the step 1 screen, any time = definition of the frozen code's meta | Total | 104 | 961 | 1,416,952 |

- "All records" of population C: 104 cases, 961 records (expected 104 cases, 961 records): **agrees**.
- Reference row against the meta of the real run of the frozen code ("cases with records not on whole minutes" in the summary table of the registered run): R0 51 cases vs 51 cases; population C 104 cases vs 104 cases: **same**.
- Display names of the records not on whole minutes (definition: all records):

| Population | Source | Display name | Records |
|---|---|---|---|
| R0 | Arterial | Arterial Line BP (ART) | 10 |
| R0 | Arterial | Arterial Line MAP (ART) | 10 |
| R0 | Manually entered cuff | BP | 429 |
| R0 | Manually entered cuff | MAP (mmHg) | 67 |
| C | Manually entered cuff | BP | 736 |
| C | Manually entered cuff | MAP (mmHg) | 225 |

##### *B2. Code path of the assignment to minutes on the specification side*

- Assignment to minutes happens only in `m_points`, controlled by the argument `floor_min`; the code base has no branch by population:
  - public code repository: `R/U28_lib_m.R` line 64: `m_points <- function(rd, win, floor_min = FALSE) {`
  - public code repository: `R/U28_lib_m.R` line 67: `if (floor_min) b[, t := floor(t / 60) * 60]`
  - public code repository: `R/U28_lib_m.R` line 161: `win <- m_win(W, win_kind); pp <- m_points(rd, win, floor_min)`
  - `m_population` passes the same argument `fl` to every calculation on the specification side: lines 184, 185, 186, 189 and 191 (specification combination, order sensitivity, first valid MAP, the five D3 starts, the 8 combinations).

    - The driver script sets `fl` only in the call: public code repository: `R/U28_m.R` line 11: `if (pop == "C") { d <- load_C(); ids <- d$LOG_ID; rd <- m_readings_mover(raw_C(ids)); it <- info_times(ids)` (the same statement ends with `fl <- TRUE`; see lines 12 and 15); for VitalDB `fl <- FALSE` (line 20); afterwards all three populations call the same public code repository: `R/U28_m.R` line 22: `R <- m_population(rd, tm, art_ref, eng_ref, fl, NBOOT, SEED_BOOT)`.
    - Lines of public code repository: `R/U28_lib_m.R` that refer to a population name ("R0", "VDB", pop): none.
- Conclusion: the specification side of R0 and of population C follows the same code path (`fl = TRUE`), and assignment to minutes is applied to both; VitalDB is not floored (its readings are already per-minute medians).

[Note added later: line numbers refer to `R/U28_lib_m.R` at tag v3-prereal-freeze-r2; after the correction described in Supplement S2 (tag u42-d3fix-code-r1) the same lines are 69, 72, 169, 192, 193, 194, 197, 199 and 232.]

##### *B3. Bootstrap failures in Module L*

- **When a resample counts as failed (standardized risks, `l_adjusted`)**: `l_fit` is refitted on the resample; any of the following counts as a failure, and the standardized risks of all groups in that resample are recorded as missing:
    - public code repository: `R/U28_lib_l.R` line 35: `if (fb$ok && length(fb$beta) == length(f$beta) && all(is.finite(fb$beta))) gstd(fb$beta, G, Xc) else rep(NA_real_, length(lv)) }, numeric(length(lv))))`
    - That is, `l_fit` returns ok = FALSE, or the number of coefficients differs from the full-sample model, or a coefficient is not finite.
    - Rules of `l_fit`:
        - public code repository: `R/U28_lib_l.R` line 18: `X <- cbind(G, Xc); zero <- any(colSums(G[y == 1, , drop = FALSE]) == 0)`: when a group (dummy variable) has no event in the

resample (including a group that does not appear in the resample at all), Firth regression is used directly instead of logistic regression;

    - public code repository: `R/U28_lib_l.R` line 19: `if (!zero) { f <- fit_logit(cbind(1, X), y, seq_len(ncol(G)) + 1); if (f$ok) return(list(ok = TRUE, method = "logistic", beta = f$coef, firth = FALSE)) }`: otherwise logistic regression first; Firth regression if the v1.1 rule or the stability check fails;
    - Firth fails with an error (public code repository: `R/U28_lib_l.R` line 22: `if (is.null(g)) return(list(ok = FALSE, method = "Firth")); ct <- g$control; cv <- unname(g$conv)`) or does not meet the convergence criteria of logistf (public code repository: `R/U28_lib_l.R` line 23: `if (!(all(is.finite(cv)) && cv[1] <= ct$lconv && cv[2] <= ct$gconv && cv[3] <= ct$xconv && unname(g$iter[1]) < ct$maxit)) return(list(ok = FALSE, method = "Firth"))`) → ok = FALSE.
- **When a resample counts as failed (ORs of the two flags, `l_flag_or`)**: `l_fit` is fitted once for each flag (one flag column + core covariates); when ok = FALSE, that flag's coefficient for the resample is recorded as missing:
  - public code repository: `R/U28_lib_l.R` line 43: `b1 <- function(flag, i) { r <- l_fit(matrix(as.numeric(flag[i]), ncol = 1), Xc[i, , drop = FALSE], y[i]); if (r$ok) r$beta[2] else NA_real_ }`
  - public code repository: `R/U28_lib_l.R` line 46: `rat <- bs[, 2] - bs[, 1]`: the ratio of the two ORs is missing when either is missing.
- **Discarded or redrawn**: discarded, not redrawn. The number of resamples is fixed at 2,000 (fixed seed); a failed resample is only recorded as missing.
- **Source of the CIs**: from successful resamples only:
  - Standardized risks: public code repository: `R/U28_lib_l.R` line 38: `lo = ifelse(rep_ok, apply(bs, 2, quantile, .025, na.rm = TRUE),`

`NA_real_), hi = ifelse(rep_ok, apply(bs, 2, quantile, .975, na.rm = TRUE), NA_real_),` (na.rm = TRUE); the reported number of failures is public code repository: `R/U28_lib_l.R` line 39: `Reported = ifelse(rep_ok, "Reported", ifelse(e_g == 0, "No events; described only", "Fewer than 40 patients or fewer than 10 events; described only")), bootstrap_failed = sum(is.na(bs[, 1]))) }`.

  - ORs of the two flags: public code repository: `R/U28_lib_l.R` line 47: `data.table(OR_reference = exp(br), OR_reference_lo = exp(quantile(bs[, 1], .025, na.rm = TRUE)), OR_reference_hi = exp(quantile(bs[, 1], .975, na.rm = TRUE)),`; the CI of each OR uses only the resamples in which that flag was fitted successfully, and the ratio only those in which both were; the reported number of failures is public code repository: `R/U28_lib_l.R` line 49: `OR_ratio = exp(bc - br), OR_ratio_lo = exp(quantile(rat, .025, na.rm = TRUE)), OR_ratio_hi = exp(quantile(rat, .975, na.rm = TRUE)), bootstrap_failed = sum(is.na(rat))) }` (that is, the number of missing ratios).

- **Reasons for failure**: not logged. The code only counts failures and does not record the reason for each (which group had no event or did not appear, logistic or Firth regression, error or non-convergence), and the run logs contain no per-resample reasons; as instructed, nothing was rerun for this.

##### *B4. Sign of ΔAIC in secondary analysis 3*

- public code repository: `R/U28_lib_c1.R` line 68: `list(Xf = Xf, Xc = Xc, H1 = d$H1, x10 = d$H1 / 10, i15 = as.numeric(d$H1 >= 15), i15gt = as.numeric(d$H1 > 15), i30 = as.numeric(d$H1 >= 30), sp = sp,`: indicator = engine minutes ≥ 30.

- public code repository: `R/U28_lib_c1.R` line 188: `idx <- rows(y); a <- est_logit(sub(SETS(DS, s), idx), cbind(i30 = DS$i30[idx]), y[idx], "i30"); b <- est_logit(sub(SETS(DS, s), idx), cbind(x10 =`

`DS$x10[idx]), y[idx], "x10")`: a = model with the ≥30-minute indicator, b = model with linear minutes (per 10 minutes), same adjustment set and same cases.

- public code repository: `R/U28_lib_c1.R` line 189: `data.table(outcome = if (h == "CH3a") "O2" else "O4", set = s, delta_aic = if (a$ok && b$ok) a$aic - b$aic else NA_real_) }))`.
- Conclusion: ΔAIC = AIC(≥30-minute indicator) − AIC(linear minutes); a negative value means that the indicator fits better. U29 results: O2 −2.823, O4 −1.352.

##### *B5. Rows of item 6 with an estimate of exactly zero*

- Code that determines the direction: public code repository: `R/U28_lib_m.R` line 224: `W[,:=(same_direction_R0_VitalDB = sign(nd_R0) == sign(nd_VDB), same_direction_C_VitalDB = sign(nd_C) == sign(nd_VDB), CI_overlap_R0_VitalDB = lo_R0 <= hi_VDB & lo_VDB <= hi_R0, CI_overlap_C_VitalDB = lo_C <= hi_VDB & lo_VDB <= hi_C)]`; `sign(0)` = 0, so when one side is exactly 0 and the other is not 0, the row is recorded as "different direction" (the same when both are 0). Frozen outputs are not changed.
- Of the 37 rows, those recorded as different in direction: R0 and VitalDB 5, population C and VitalDB 5 (10 in total). Each is classified below (net differences are the exact values in each population's item files): 4 because one estimate is exactly 0, and 6 in which neither is 0 and the directions are truly opposite.

| Pair of populations | Item | Comparison | Subset | R0 | Population C | VitalDB | Reason |
| --- | --- | --- | --- | --- | --- | --- | --- |
| R0 and VitalDB | item3_paths | f_eng_5_full → f_spec_5_full | Arterial line | 0 (exactly 0) | 0.0037 | -0.0027 | One side exactly 0 |
| R0 and VitalDB | item3_vs_spec | f_eng_5_full vs specification combination | Arterial line | 0 (exactly 0) | -0.0037 | 0.0027 | One side exactly 0 |
| Population C and VitalDB | item3_paths | f_spec_5_full → f_spec_15_full | Arterial line | 0.0062 | 0 (exactly 0) | 0.0067 | One side exactly 0 |
| Population C and VitalDB | item3_vs_spec | f_spec_15_full vs specification combination | Arterial line | 0.0062 | 0 (exactly 0) | 0.0067 | One side exactly 0 |
| R0 and VitalDB | item1 | Engine >15 vs specification >15 (excluding cases whose first valid MAP in the specification window is <65) | Arterial line | 0.0034 | -0.0040 | -0.0133 | Truly opposite directions |
| R0 and VitalDB | item1 | Engine ≥15 vs specification ≥15 (sensitivity) | Arterial line | -0.0156 | -0.0112 | 0.0013 | Truly opposite directions |
| R0 and VitalDB | item3_paths | f_eng_15_full → f_spec_15_full | Arterial line | 0.0031 | -0.0112 | -0.0067 | Truly opposite directions |
| Population C and VitalDB | item1 | Engine ≥15 vs specification ≥15 (sensitivity) | Arterial line | -0.0156 | -0.0112 | 0.0013 | Truly opposite directions |
| Population C and VitalDB | item3_paths | f_eng_5_full → f_spec_5_full | Arterial line | 0 (exactly 0) | 0.0037 | -0.0027 | Truly opposite directions |
| Population C and VitalDB | item3_vs_spec | f_eng_5_full vs specification combination | Arterial line | 0 (exactly 0) | -0.0037 | 0.0027 | Truly opposite directions |

### A12.18 S12.2 Diagnosis of bootstrap failures (U29c, post hoc; tags u29c-plan-r1 and u29c-diag-r1)

*Moved from Supplementary Digital Content (S1–S12), section S12.2 (draft v8).*

Generated: 2026-10-23 23:41. **Post hoc diagnosis**: the registered results are unchanged, and tag v3-real-r1 remains authoritative. Plan public code repository: `protocol/U29c_plan.md` (tag u29c-plan-r1, committed before running); script public code repository: `R/U29c_lboot_diag.R`; frozen files not changed. Numbers of patients and events are exact (manuscript convention; generated for U25c by public code repository: R/U25c_supp_u29bc_exact.R); failure counts are numbers of resamples (2,000 per item), not patients. [MOVER counts of 1 to 10 of patients or events are now shown as <11; see the opening of this file.]

#### *Reproduction check (step 3)*

Rerun with the same seed and the same 2,000 resamples; the failure counts, point estimates and CIs are compared cell by cell with the result files of v3-real-r1:

| Item | Standardized risks (estimates, CIs, failures) | Flag ORs (two ORs, ratio, CIs, failures) |
| --- | --- | --- |
| VitalDB, primary contrast | Identical | Identical |
| VitalDB, secondary contrast | Identical | Identical |
| Population C, secondary contrast | Identical | Identical |
| R0, primary contrast | Identical | Identical |

#### *VitalDB, primary contrast*

Failed resamples: standardized risks 279; ratio of ORs 245 (reference-flag model failed 245 times, comparison-flag model 245 times). Fits in the step 5 refit: standardized risks 0, flag models 0.

**Table 1. Failures by reason** (one row per failed fit; in the flag ORs the two flags are counted separately)

| Fit | Reason for Firth | Result | Count |
| --- | --- | --- | --- |
| Reference-flag model | Logistic regression failed (singular information matrix) → Firth | Firth error (LAPACK dpotrf failed: matrix is not positive definite (info = 5)) | 245 |

| Fit | Reason for Firth | Result | Count |
| --- | --- | --- | --- |
| Four-group model | Logistic regression failed (singular information matrix) → Firth | Firth error (LAPACK dpotrf failed: matrix is not positive definite (info = 7)) | 235 |
| Four-group model | A group had no events or was not drawn → Firth (flagged only under the comparison rule: no events) | Firth error (LAPACK dpotrf failed: matrix is not positive definite (info = 7)) | 38 |
| Four-group model | Logistic regression failed (stability check not passed) → Firth | Firth error (LAPACK dpotrf failed: matrix is not positive definite (info = 7)) | 5 |
| Four-group model | A group had no events or was not drawn → Firth (flagged only under the comparison rule: not drawn) | Firth error (LAPACK dpotrf failed: matrix is not positive definite (info = 4)) | 1 |
| Comparison-flag model | Logistic regression failed (singular information matrix) → Firth | Firth error (LAPACK dpotrf failed: matrix is not positive definite (info = 5)) | 245 |

**Table 2. Sparsity of covariate levels** (only the 0 / 1 columns of the core covariates; one resample can have several sparse levels at once; failed and successful resamples side by side)

| Model | Covariate level: condition | In failed resamples | In successful resamples |
| --- | --- | --- | --- |
| Four-group model (standardized risks) | asa34-5: not drawn | 278 | 0 |
| Four-group model (standardized risks) | asa34-5: number of events 0 | 0 | 477 |
| Four-group model (standardized risks) | asa34-5: number of non-events 0 | 0 | 457 |
| Flag models (OR) | asa34-5: not drawn | 245 | 0 |
| Flag models (OR) | asa34-5: number of events 0 | 0 | 476 |
| Flag models (OR) | asa34-5: number of non-events 0 | 0 | 492 |

**Table 3. Sensitivity analysis (post hoc): resamples failing because Firth reached maxit refitted with maxit = 200** (the registered results remain the main results)

| Quantity | Registered result (v3-real-r1) | maxit = 200 |
| --- | --- | --- |
| Standardized risk: concordant not flagged (n = 844, events 187) | 0.248 (0.219–0.279) | 0.248 (0.219–0.279) |
| Standardized risk: concordant flagged (n = 452, events 141) | 0.263 (0.225–0.301) | 0.263 (0.225–0.301) |
| Standardized risk: flagged only under the reference rule (n = 22, events 9) | — | — |
| Standardized risk: flagged only under the comparison rule (n = 8, events 2) | — | — |
| Standardized risks: failed resamples | 279 | 279 |

| Quantity | Registered result (v3-real-r1) | maxit = 200 |
| --- | --- | --- |
| OR (reference flag) | 1.126 (0.836–1.496) | 1.126 (0.836–1.496) |
| OR (comparison flag) | 1.060 (0.778–1.399) | 1.060 (0.778–1.399) |
| Ratio of ORs | 0.941 (0.839–1.050) | 0.941 (0.839–1.050) |
| Ratio of ORs: failed resamples (failures of the reference / comparison flag model) | 245 (245 / 245) | 245 |

*VitalDB, secondary contrast*

Failed resamples: standardized risks 745; ratio of ORs 753 (reference-flag model failed 753 times, comparison-flag model 753 times). Fits in the step 5 refit: standardized risks 0, flag models 0.

**Table 1. Failures by reason** (one row per failed fit; in the flag ORs the two flags are counted separately)

| Fit | Reason for Firth | Result | Count |
| --- | --- | --- | --- |
| Reference-flag model | Logistic regression failed (singular information matrix) → Firth | Firth error (LAPACK dpotrf failed: matrix is not positive definite (info = 5)) | 753 |
| Four-group model | Logistic regression failed (singular information matrix) → Firth | Firth error (LAPACK dpotrf failed: matrix is not positive definite (info = 7)) | 617 |
| Four-group model | A group had no events or was not drawn → Firth (flagged only under the comparison rule: no events) | Firth error (LAPACK dpotrf failed: matrix is not positive definite (info = 7)) | 85 |
| Four-group model | Logistic regression failed (stability check not passed) → Firth | Firth error (LAPACK dpotrf failed: matrix is not positive definite (info = 7)) | 34 |
| Four-group model | A group had no events or was not drawn → Firth (flagged only under the comparison rule: not drawn) | Firth error (LAPACK dpotrf failed: matrix is not positive definite (info = 4)) | 9 |
| Comparison-flag model | Logistic regression failed (singular information matrix) → Firth | Firth error (LAPACK dpotrf failed: matrix is not positive definite (info = 5)) | 753 |

**Table 2. Sparsity of covariate levels** (only the 0 / 1 columns of the core covariates; one resample can have several sparse levels at once; failed and successful resamples side by side)

| Model | Covariate level: condition | In failed resamples | In successful resamples |
| --- | --- | --- | --- |
| Four-group model (standardized risks) | asa34-5: not drawn | 739 | 0 |

| Model | Covariate level: condition | In failed resamples | In successful resamples |
| --- | --- | --- | --- |
| Four-group model (standardized risks) | asa34-5: number of events 0 | 6 | 1255 |
| Flag models (OR) | asa34-5: not drawn | 753 | 0 |
| Flag models (OR) | asa34-5: number of events 0 | 0 | 1247 |

**Table 3. Sensitivity analysis (post hoc): resamples failing because Firth reached maxit refitted with maxit = 200** (the registered results remain the main results)

| Quantity | Registered result (v3-real-r1) | maxit = 200 |
| --- | --- | --- |
| Standardized risk: concordant not flagged (n = 437, events 113) | 0.290 (0.250–0.336) | 0.290 (0.250–0.336) |
| Standardized risk: concordant flagged (n = 231, events 91) | 0.330 (0.273–0.391) | 0.330 (0.273–0.391) |
| Standardized risk: flagged only under the reference rule (n = 52, events 11) | 0.211 (0.108–0.324) | 0.211 (0.108–0.324) |
| Standardized risk: flagged only under the comparison rule (n = 5, events 2) | — | — |
| Standardized risks: failed resamples | 745 | 745 |
| OR (reference flag) | 1.088 (0.738–1.591) | 1.088 (0.738–1.591) |
| OR (comparison flag) | 1.318 (0.886–1.922) | 1.318 (0.886–1.922) |
| Ratio of ORs | 1.211 (0.976–1.494) | 1.211 (0.976–1.494) |
| Ratio of ORs: failed resamples (failures of the reference / comparison flag model) | 753 (753 / 753) | 753 |

*Population C, secondary contrast*

Failed resamples: standardized risks 112; ratio of ORs 0 (reference-flag model failed 0 times, comparison-flag model 0 times). Fits in the step 5 refit: standardized risks 0, flag models 0.

**Table 1. Failures by reason** (one row per failed fit; in the flag ORs the two flags are counted separately)

| Fit | Reason for Firth | Result | Count |
| --- | --- | --- | --- |
| Four-group model | A group had no events or was not drawn → Firth (flagged only under the comparison rule: not drawn) | Firth error (LAPACK dpotrf failed: matrix is not positive definite (info = 4)) | 112 |

**Table 2. Sparsity of covariate levels** (only the 0 / 1 columns of the core covariates; one resample can have several sparse levels at once; failed and successful resamples side by side)

| Note |
| --- |
| No sparse dummy variable in any resample |

**Table 3. Sensitivity analysis (post hoc): resamples failing because Firth reached maxit refitted with maxit = 200** (the registered results remain the main results)

| Quantity | Registered result (v3-real-r1) | maxit = 200 |
| --- | --- | --- |
| Standardized risk: concordant not flagged (n = 283, events 74) | 0.319 (0.268–0.373) | 0.319 (0.268–0.373) |
| Standardized risk: concordant flagged (n = 183, events masked) | 0.454 (0.389–0.524) | 0.454 (0.389–0.524) |
| Standardized risk: flagged only under the reference rule (n = 65, events 33) | 0.465 (0.361–0.568) | 0.465 (0.361–0.568) |
| Standardized risk: flagged only under the comparison rule (n = 3, events <11) | — | — |
| Standardized risks: failed resamples | 112 | 112 |
| OR (reference flag) | 2.051 (1.331–3.292) | 2.051 (1.331–3.292) |
| OR (comparison flag) | 1.712 (1.099–2.785) | 1.712 (1.099–2.785) |
| Ratio of ORs | 0.835 (0.591–1.154) | 0.835 (0.591–1.154) |
| Ratio of ORs: failed resamples (failures of the reference / comparison flag model) | 0 (0 / 0) | 0 |

*Discovery cohort R0, primary contrast*

Failed resamples: standardized risks 4; ratio of ORs 0 (reference-flag model failed 0 times, comparison-flag model 0 times). Fits in the step 5 refit: standardized risks 0, flag models 0.

**Table 1. Failures by reason** (one row per failed fit; in the flag ORs the two flags are counted separately)

| Fit | Reason for Firth | Result | Count |
| --- | --- | --- | --- |
| Four-group model | A group had no events or was not drawn → Firth (flagged only under the comparison rule: not drawn) | Firth error (LAPACK dpotrf failed: matrix is not positive definite (info = 4)) | 4 |

**Table 2. Sparsity of covariate levels** (only the 0 / 1 columns of the core covariates; one resample can have several sparse levels at once; failed and successful resamples side by side)

| Note |
| --- |
| No sparse dummy variable in any resample |

**Table 3. Sensitivity analysis (post hoc): resamples failing because Firth reached maxit refitted with maxit = 200** (the registered results remain the main results)

| Quantity | Registered result (v3-real-r1) | maxit = 200 |
| --- | --- | --- |
| Standardized risk: concordant not flagged (n = 453, events 95) | 0.251 (0.212–0.294) | 0.251 (0.212–0.294) |
| Standardized risk: concordant flagged (n = 259, events 83) | 0.248 (0.201–0.301) | 0.248 (0.201–0.301) |
| Standardized risk: flagged only under the reference rule (n = 12, events <11) | — | — |
| Standardized risk: flagged only under the comparison rule (n = 6, events <11) | — | — |
| Standardized risks: failed resamples | 4 | 4 |
| OR (reference flag) | 0.950 (0.628–1.450) | 0.950 (0.628–1.450) |
| OR (comparison flag) | 1.012 (0.656–1.558) | 1.012 (0.656–1.558) |
| Ratio of ORs | 1.065 (0.913–1.231) | 1.065 (0.913–1.231) |
| Ratio of ORs: failed resamples (failures of the reference / comparison flag model) | 0 (0 / 0) | 0 |

### A13. Record-masking stress test: additional tables and records

[Note added later: new section, accompanying Supplement S11.8 (post hoc; exposure data only; plan `protocol/U44_plan.md`, tag u44-plan-r1; presentation commitment `protocol/U44_presentation_commitment.md`, tag u44-present-r1; results tag u44-r1). Tables are translated from the exact-count version of the U44 report without change to any number.]

#### A13.1 Program checks

All checks passed; a failure of any of them would have stopped the analysis before any result was reported (frozen plan, section 8, and the monotonicity check added after freezing and before any result).

- Monotonicity: in each masked replicate, between adjacent carry-forward limits H did not fall, H + U did not rise, and flagged or not-flagged-regardless classifications did not change (at both the >15 and the ≥15 bound); indeterminate classifications could only become definite. This holds by construction and was used as a program check.
- End of the monitoring period: retained readings are those from the start of the monitoring period up to but not including its end; the code already excluded a reading at the end, so it was not changed (synthetic test 21).
- Panel B reproduction (stop condition): Module M item 4 of the registered analysis, in the version after the correction of Supplement S2.8 (repository files `output_safe/U42/J1/output_safe/U29_results_d3fix.md`, with cells shown as <11 checked as 1–10, and `manuscript/_supp_parts/U29_results_exact.md`, cell by cell; the full-resolution rows are not affected by the correction). With 15-minute carry-forward, only arterial-line cases were reported in the registered output, so only they were checked.

*Program checks by scenario*

| Cohort | Scenario | Cases | Masked replicates | Every replicate contains Href at a 1-minute limit | S0: H = Href and U = 0 in every case at limits of 2–15 minutes | Monotonicity across carry-forward limits (every replicate, 1 < 2 < 3 < 5 < 10 < 15) |
|---|---|---|---|---|---|---|
| Confirmation cohort | S0 | 298 | 298 | yes | yes | yes (0 violations) |
| Confirmation cohort | S1 | 298 | 2,384 | yes | — | yes (0 violations) |
| Confirmation cohort | S2 | 298 | 23,542 | yes | — | yes (0 violations) |
| Confirmation cohort | S2s | 298 | 23,542 | yes | — | yes (0 violations) |
| Confirmation cohort | S2b | 298 | 23,542 | yes | — | yes (0 violations) |
| Confirmation cohort | S2c | 298 | 23,542 | yes | — | yes (0 violations) |
| Confirmation cohort | S3 | 298 | 70,626 | yes | — | yes (0 violations) |
| Discovery cohort | S0 | 178 | 178 | yes | yes | yes (0 violations) |
| Discovery cohort | S1 | 178 | 1,424 | yes | — | yes (0 violations) |
| Discovery cohort | S2 | 178 | 20,292 | yes | — | yes (0 violations) |
| Discovery cohort | S2s | 178 | 20,292 | yes | — | yes (0 violations) |
| Discovery cohort | S2b | 178 | 20,292 | yes | — | yes (0 violations) |
| Discovery cohort | S2c | 178 | 20,292 | yes | — | yes (0 violations) |
| Discovery cohort | S3 | 178 | 60,876 | yes | — | yes (0 violations) |

| Cohort | Scenario | Cases | Masked replicates | Every replicate contains Href at a 1-minute limit | S0: H = Href and U = 0 in every case at limits of 2–15 minutes | Monotonicity across carry-forward limits (every replicate, 1 < 2 < 3 < 5 < 10 < 15) |
|---|---|---|---|---|---|---|
| VitalDB | S0 | 608 | 608 | yes | yes | yes (0 violations) |
| VitalDB | S1 | 608 | 4,864 | yes | — | yes (0 violations) |
| VitalDB | S2 | 608 | 27,360 | yes | — | yes (0 violations) |
| VitalDB | S2s | 608 | 27,360 | yes | — | yes (0 violations) |
| VitalDB | S2b | 608 | 27,360 | yes | — | yes (0 violations) |
| VitalDB | S2c | 608 | 27,360 | yes | — | yes (0 violations) |
| VitalDB | S3 | 608 | 82,080 | yes | — | yes (0 violations) |

##### *Reproduction of reported numbers by Panel B (stop condition)*

| Cohort | Rule | Subset | Bound | Line (output_safe version / exact version) | Cases | Flagged | Not flagged regardless | Indeterminate | Reproduced |
|---|---|---|---|---|---|---|---|---|---|
| Confirmation cohort | Specification combination | All | >15 | line 298 / line 298 | 1,690 | 488 | 880 | 322 | yes |
| Confirmation cohort | Specification combination | All | ≥15 | line 299 / line 299 | 1,690 | 525 | 835 | 330 | yes |
| Confirmation cohort | Specification combination | Arterial line | >15 | line 302 / line 302 | 534 | 248 | 245 | 41 | yes |
| Confirmation cohort | Specification combination | Arterial line | ≥15 | line 303 / line 303 | 534 | 256 | 230 | 48 | yes |
| Confirmation cohort | Specification combination | Other | >15 | line 306 / line 306 | 1,156 | 240 | 635 | 281 | yes |
| Confirmation cohort | Specification combination | Other | ≥15 | line 307 / line 307 | 1,156 | 269 | 605 | 282 | yes |
| Confirmation cohort | f_spec_15_full | Arterial line | >15 | line 332 / line 332 | 534 | 248 | 280 | 6 | yes |
| Confirmation cohort | f_spec_15_full | Arterial line | ≥15 | line 333 / line 333 | 534 | 257 | 270 | 7 | yes |
| Discovery cohort | Specification combination | All | >15 | line 181 / line 181 | 730 | 265 | 331 | 134 | yes |
| Discovery cohort | Specification combination | All | ≥15 | line 182 / line 182 | 730 | 277 | 313 | 140 | yes |
| Discovery cohort | Specification combination | Arterial line | >15 | line 185 / line 185 | 320 | 181 | 113 | 26 | yes |
| Discovery cohort | Specification combination | Arterial line | ≥15 | line 186 / line 186 | 320 | 182 | 106 | 32 | yes |
| Discovery cohort | Specification combination | Other | >15 | line 189 / line 189 | 410 | 84 | 218 | 108 | yes |
| Discovery cohort | Specification combination | Other | ≥15 | line 190 / line 190 | 410 | 95 | 207 | 108 | yes |
| Discovery cohort | f_spec_15_full | Arterial line | >15 | line 215 / line 215 | 320 | 183 | 137 | 0 | yes |
| Discovery cohort | f_spec_15_full | Arterial line | ≥15 | line 216 / line 216 | 320 | 183 | 136 | 1 | yes |
| VitalDB | Specification combination | All | >15 | line 415 / line 415 | 1,363 | 475 | 586 | 302 | yes |
| VitalDB | Specification combination | All | ≥15 | line 416 / line 416 | 1,363 | 509 | 584 | 270 | yes |

| Cohort | Rule | Subset | Bound | Line (output_safe version / exact version) | Cases | Flagged | Not flagged regardless | Indeterminate | Reproduced |
|---|---|---|---|---|---|---|---|---|---|
| VitalDB | Specification combination | Arterial line | >15 | line 419 / line 419 | 745 | 293 | 322 | 130 | yes |
| VitalDB | Specification combination | Arterial line | ≥15 | line 420 / line 420 | 745 | 315 | 320 | 110 | yes |
| VitalDB | Specification combination | Other | >15 | line 423 / line 423 | 618 | 182 | 264 | 172 | yes |
| VitalDB | Specification combination | Other | ≥15 | line 424 / line 424 | 618 | 194 | 264 | 160 | yes |
| VitalDB | f_spec_15_full | Arterial line | >15 | line 449 / line 449 | 745 | 298 | 443 | 4 | yes |
| VitalDB | f_spec_15_full | Arterial line | ≥15 | line 450 / line 450 | 745 | 317 | 423 | 5 | yes |

#### *Further program checks*

| | Confirmation cohort | Discovery cohort | VitalDB |
| --- | --- | --- | --- |
| S2b and paired S2c: pairs; equal number of readings in every pair, equal to the readings in the S2b mask table | 23,542; yes | 20,292; yes | 27,360; yes |
| S2b stops (no longer interval in the pooled set either) (S2b replicates) | 0 (23,542) | 0 (20,292) | 0 (27,360) |
| S2 replicates with no retained reading in the monitoring period (all unknown) (S2 replicates) | 0 (23,542) | 0 (20,292) | 0 (27,360) |
| S2 shifted: replicates with all time unknown | 0 | 0 | 0 |
| Reference cases with <20 / <50 / <200 / 0 candidate donors | 6 / 19 / 47 / 0 | 5 / 15 / 51 / 0 | 1 / 1 / 2 / 0 |
| Smallest number of candidate donors | 9 | 4 | 9 |
| Minutes beyond the donor window counted as unknown when no candidate existed (total) | (no such case) | (no such case) | (no such case) |
| Shift: $0 \le \delta \le \lfloor \text{donor window} - \text{required length} \rfloor$ (0 if shorter); range of $\delta$, min | yes; 0–657 | yes; 0–719 | yes; 0–542 |
| Panel B (not a stop condition): cases violating monotonicity as the limit increases (H falls / H + U rises / definite classifications swap / a definite classification becomes indeterminate) | 0 | 0 | 0 |

**SHA-256 of the mask tables** (stored with case identifiers in the local repository only, not released; the SHA-256 of the result files are in the run directories):

```
ba0d166289ee690de1fd7e90d3eead3353062aa46942e6acc807bfdfc0ea3554  C/mask_S0.csv  rows=298
de6899154927a147c5f9ffb7352d52027754b4b458af9a189217961011804554  C/mask_S1.csv  rows=2384
2400a2394f1c4259499c471fc6966a5e63a4d1092916fb8e9b92929916090bd2  C/mask_S2.csv  rows=23542
2400a2394f1c4259499c471fc6966a5e63a4d1092916fb8e9b92929916090bd2  C/mask_S2s.csv  rows=23542
7d524e6edfa2205ee910258af28fa8ad93be6fbe977f8eddca0df0cb81952816  C/mask_S2b.csv  rows=2157751
8acb0f534fab0fba154a28a570ffaab60406d07b0afcbcdfc7d5b58b5ad2feb8  C/mask_S2c.csv  rows=23542
19e55191286c4dbb30132a0e9d1515adf8b91bc631a5317f6fa4cd46122cf233  C/mask_S3.csv  rows=70626
99114064cf3277acd35cd35feea4af09217edeacb7fb55229ea4236223190b73  R0/mask_S0.csv  rows=178
4066c41f40d8a710cb825e320867965c8867003a7e96fa628ca2b45e715cfa79  R0/ma
```

```
sk_S1.csv  rows=1424
f5fe1c392ff9ff8a85736e826c12782384f2c16fe54600ca6b10d27ad97d9339  R0/ma
sk_S2.csv  rows=20292
f5fe1c392ff9ff8a85736e826c12782384f2c16fe54600ca6b10d27ad97d9339  R0/ma
sk_S2s.csv  rows=20292
9cdbf4bb8060abde162b24713eff6c8663f0871b5fee2b00e8eb88110d0f030a  R0/ma
sk_S2b.csv  rows=2076998
681a559afa90680dd42c18c342c49853b7028139f7845c2fbed46cdb3d313f07  R0/ma
sk_S2c.csv  rows=20292
fc9113752404404e8637d9c5e11f5e941e4eacd6c3e992edab17fe1ddee24d8f  R0/ma
sk_S3.csv  rows=60876
b4f251878e24ac7ea13ee8a72deab6ba6ea130ddc433905f9aedd448f157304c  VDB/m
ask_S0.csv  rows=608
300814d71bd499346ecd9385d7449d0265bd528f35f7a14e68f38d9809988ed4  VDB/m
ask_S1.csv  rows=4864
f64459b27c90eba9ec073dd6fa630667a1ab6148c430073142e37fd4f5a1816c  VDB/m
ask_S2.csv  rows=27360
f64459b27c90eba9ec073dd6fa630667a1ab6148c430073142e37fd4f5a1816c  VDB/m
ask_S2s.csv  rows=27360
5bbfd42e07ebfc8a505d028c79710022c63508149c86ead39a9e56ae9a77e77a  VDB/m
ask_S2b.csv  rows=1775215
859d39e36c708b5bfc1edd05bff0ed3f965bea4d4ce70a71a35852097acb8a61  VDB/m
ask_S2c.csv  rows=27360
3985a7e279d1d72284d655363c004aef2b34ffb6312c879d487d72db3871f796  VDB/m
ask_S3.csv  rows=82080
```

#### A13.2 Transition tables (all scenarios)

Reference classification against the three masked classifications; each row gives the mean proportion over cases of that reference classification.

#### **Confirmation cohort** (298 eligible reference cases, 127 reference-flagged; R = 79)

| Scenario | Carry-forward limit | Reference classification | Cases | Flagged | Not flagged regardless | Indeterminate |
|---|---|---|---|---|---|---|
| S0 no masking | 5 min | Flagged | 127 | 100.00% | 0.00% | 0.00% |
| S0 no masking | 5 min | Unflagged | 171 | 0.00% | 100.00% | 0.00% |
| S0 no masking | 15 min | Flagged | 127 | 100.00% | 0.00% | 0.00% |
| S0 no masking | 15 min | Unflagged | 171 | 0.00% | 100.00% | 0.00% |
| S1 regular sampling, every 3 minutes | 5 min | Flagged | 127 | 96.59% | 2.10% | 1.31% |
| S1 regular sampling, every 3 minutes | 5 min | Unflagged | 171 | 2.92% | 93.96% | 3.12% |
| S1 regular sampling, every 3 minutes | 15 min | Flagged | 127 | 96.59% | 2.10% | 1.31% |
| S1 regular sampling, every 3 minutes | 15 min | Unflagged | 171 | 2.92% | 93.96% | 3.12% |
| S1 regular sampling, every 5 minutes | 5 min | Flagged | 127 | 89.61% | 4.88% | 5.51% |
| S1 regular sampling, every 5 minutes | 5 min | Unflagged | 171 | 3.86% | 89.12% | 7.02% |
| S1 regular sampling, every 5 minutes | 15 min | Flagged | 127 | 89.61% | 4.88% | 5.51% |
| S1 regular sampling, every 5 minutes | 15 min | Unflagged | 171 | 3.86% | 89.12% | 7.02% |
| **S2 transplanted cuff recording times (primary scenario)** | 5 min | Flagged | 127 | 88.34% | 1.26% | 10.41% |
| **S2 transplanted cuff recording times (primary scenario)** | 5 min | Unflagged | 171 | 4.29% | 68.23% | 27.48% |
| **S2 transplanted cuff recording times (primary scenario)** | 15 min | Flagged | 127 | 91.54% | 3.23% | 5.23% |
| **S2 transplanted cuff recording times (primary scenario)** | 15 min | Unflagged | 171 | 5.39% | 84.98% | 9.63% |
| S2 shifted (sensitivity analysis) | 5 min | Flagged | 127 | 87.12% | 1.28% | 11.60% |
| S2 shifted (sensitivity analysis) | 5 min | Unflagged | 171 | 4.30% | 66.70% | 29.00% |
| S2 shifted (sensitivity analysis) | 15 min | Flagged | 127 | 90.72% | 3.61% | 5.67% |
| S2 shifted (sensitivity analysis) | 15 min | Unflagged | 171 | 5.55% | 84.89% | 9.56% |
| S2b pressure-dependent sampling | 5 min | Flagged | 127 | 85.84% | 1.15% | 13.02% |
| S2b pressure-dependent sampling | 5 min | Unflagged | 171 | 3.10% | 57.77% | 39.13% |
| S2b pressure-dependent sampling | 15 min | Flagged | 127 | 87.32% | 4.49% | 8.19% |
| S2b pressure-dependent sampling | 15 min | Unflagged | 171 | 4.05% | 81.58% | 14.38% |
| S2c count-matched control for S2b | 5 min | Flagged | 127 | 89.42% | 2.45% | 8.12% |
| S2c count-matched control for S2b | 5 min | Unflagged | 171 | 4.03% | 79.91% | 16.06% |
| S2c count-matched control for S2b | 15 min | Flagged | 127 | 92.67% | 3.06% | 4.27% |
| S2c count-matched control for S2b | 15 min | Unflagged | 171 | 4.73% | 88.23% | 7.04% |
| S3 single gap, G = 5 | 5 min | Flagged | 127 | 99.78% | 0.12% | 0.10% |
| S3 single gap, G = 5 | 5 min | Unflagged | 171 | 0.43% | 97.18% | 2.39% |
| S3 single gap, G = 5 | 15 min | Flagged | 127 | 99.78% | 0.22% | 0.00% |
| S3 single gap, G = 5 | 15 min | Unflagged | 171 | 0.62% | 99.36% | 0.02% |
| S3 single gap, G = 10 | 5 min | Flagged | 127 | 99.11% | 0.00% | 0.89% |
| S3 single gap, G = 10 | 5 min | Unflagged | 171 | 0.38% | 79.50% | 20.12% |
| S3 single gap, G = 10 | 15 min | Flagged | 127 | 99.11% | 0.85% | 0.04% |
| S3 single gap, G = 10 | 15 min | Unflagged | 171 | 1.26% | 98.65% | 0.10% |
| S3 single gap, G = 20 | 5 min | Flagged | 127 | 98.16% | 0.00% | 1.84% |
| S3 single gap, G = 20 | 5 min | Unflagged | 171 | 0.33% | 0.00% | 99.67% |
| S3 single gap, G = 20 | 15 min | Flagged | 127 | 98.32% | 0.15% | 1.53% |
| S3 single gap, G = 20 | 15 min | Unflagged | 171 | 2.03% | 79.40% | 18.57% |

**Discovery cohort** (178 eligible reference cases, 88 reference-flagged; R = 114)

| Scenario | Carry-forward limit | Reference classification | Cases | Flagged | Not flagged regardless | Indeterminate |
|---|---|---|---|---|---|---|
| S0 no masking | 5 min | Flagged | 88 | 100.00% | 0.00% | 0.00% |
| S0 no masking | 5 min | Unflagged | 90 | 0.00% | 100.00% | 0.00% |
| S0 no masking | 15 min | Flagged | 88 | 100.00% | 0.00% | 0.00% |
| S0 no masking | 15 min | Unflagged | 90 | 0.00% | 100.00% | 0.00% |
| S1 regular sampling, every 3 minutes | 5 min | Flagged | 88 | 97.73% | 1.14% | 1.14% |
| S1 regular sampling, every 3 minutes | 5 min | Unflagged | 90 | 3.70% | 93.33% | 2.96% |
| S1 regular sampling, every 3 minutes | 15 min | Flagged | 88 | 97.73% | 1.14% | 1.14% |
| S1 regular sampling, every 3 minutes | 15 min | Unflagged | 90 | 3.70% | 93.33% | 2.96% |
| S1 regular sampling, every 5 minutes | 5 min | Flagged | 88 | 93.86% | 2.73% | 3.41% |
| S1 regular sampling, every 5 minutes | 5 min | Unflagged | 90 | 4.89% | 89.78% | 5.33% |
| S1 regular sampling, every 5 minutes | 15 min | Flagged | 88 | 93.86% | 2.73% | 3.41% |
| S1 regular sampling, every 5 minutes | 15 min | Unflagged | 90 | 4.89% | 89.78% | 5.33% |
| **S2 transplanted cuff recording times (primary scenario)** | 5 min | Flagged | 88 | 90.88% | 0.81% | 8.31% |
| **S2 transplanted cuff recording times (primary scenario)** | 5 min | Unflagged | 90 | 4.40% | 65.21% | 30.39% |
| **S2 transplanted cuff recording times (primary scenario)** | 15 min | Flagged | 88 | 94.80% | 1.85% | 3.35% |
| **S2 transplanted cuff recording times (primary scenario)** | 15 min | Unflagged | 90 | 5.46% | 84.61% | 9.93% |
| S2 shifted (sensitivity analysis) | 5 min | Flagged | 88 | 89.90% | 0.72% | 9.38% |
| S2 shifted (sensitivity analysis) | 5 min | Unflagged | 90 | 4.39% | 64.22% | 31.39% |
| S2 shifted (sensitivity analysis) | 15 min | Flagged | 88 | 93.56% | 1.87% | 4.57% |
| S2 shifted (sensitivity analysis) | 15 min | Unflagged | 90 | 5.28% | 84.94% | 9.78% |
| S2b pressure-dependent sampling | 5 min | Flagged | 88 | 90.06% | 0.92% | 9.02% |
| S2b pressure-dependent sampling | 5 min | Unflagged | 90 | 2.10% | 55.43% | 42.48% |
| S2b pressure-dependent sampling | 15 min | Flagged | 88 | 91.09% | 2.75% | 6.16% |
| S2b pressure-dependent sampling | 15 min | Unflagged | 90 | 3.12% | 81.43% | 15.45% |
| S2c count-matched control for S2b | 5 min | Flagged | 88 | 92.22% | 1.40% | 6.38% |
| S2c count-matched control for S2b | 5 min | Unflagged | 90 | 3.62% | 80.71% | 15.67% |
| S2c count-matched control for S2b | 15 min | Flagged | 88 | 95.74% | 1.74% | 2.51% |
| S2c count-matched control for S2b | 15 min | Unflagged | 90 | 4.29% | 88.73% | 6.98% |
| S3 single gap, G = 5 | 5 min | Flagged | 88 | 99.77% | 0.05% | 0.18% |
| S3 single gap, G = 5 | 5 min | Unflagged | 90 | 0.22% | 97.62% | 2.15% |
| S3 single gap, G = 5 | 15 min | Flagged | 88 | 99.77% | 0.23% | 0.00% |
| S3 single gap, G = 5 | 15 min | Unflagged | 90 | 0.32% | 99.65% | 0.03% |
| S3 single gap, G = 10 | 5 min | Flagged | 88 | 99.37% | 0.00% | 0.63% |
| S3 single gap, G = 10 | 5 min | Unflagged | 90 | 0.27% | 83.32% | 16.40% |
| S3 single gap, G = 10 | 15 min | Flagged | 88 | 99.41% | 0.58% | 0.01% |
| S3 single gap, G = 10 | 15 min | Unflagged | 90 | 1.35% | 98.56% | 0.10% |
| S3 single gap, G = 20 | 5 min | Flagged | 88 | 98.59% | 0.00% | 1.41% |
| S3 single gap, G = 20 | 5 min | Unflagged | 90 | 0.18% | 0.00% | 99.82% |
| S3 single gap, G = 20 | 15 min | Flagged | 88 | 98.62% | 0.00% | 1.38% |
| S3 single gap, G = 20 | 15 min | Unflagged | 90 | 1.79% | 82.89% | 15.31% |

**VitalDB** (608 eligible reference cases, 225 reference-flagged; R = 45)

| Scenario | Carry-forward limit | Reference classification | Cases | Flagged | Not flagged regardless | Indeterminate |
|---|---|---|---|---|---|---|
| S0 no masking | 5 min | Flagged | 225 | 100.00% | 0.00% | 0.00% |
| S0 no masking | 5 min | Unflagged | 383 | 0.00% | 100.00% | 0.00% |
| S0 no masking | 15 min | Flagged | 225 | 100.00% | 0.00% | 0.00% |
| S0 no masking | 15 min | Unflagged | 383 | 0.00% | 100.00% | 0.00% |
| S1 regular sampling, every 3 minutes | 5 min | Flagged | 225 | 91.41% | 3.70% | 4.89% |
| S1 regular sampling, every 3 minutes | 5 min | Unflagged | 383 | 2.26% | 94.52% | 3.22% |
| S1 regular sampling, every 3 minutes | 15 min | Flagged | 225 | 91.41% | 3.70% | 4.89% |
| S1 regular sampling, every 3 minutes | 15 min | Unflagged | 383 | 2.26% | 94.52% | 3.22% |
| S1 regular sampling, every 5 minutes | 5 min | Flagged | 225 | 85.60% | 5.24% | 9.16% |
| S1 regular sampling, every 5 minutes | 5 min | Unflagged | 383 | 2.77% | 89.09% | 8.15% |
| S1 regular sampling, every 5 minutes | 15 min | Flagged | 225 | 85.60% | 5.24% | 9.16% |
| S1 regular sampling, every 5 minutes | 15 min | Unflagged | 383 | 2.77% | 89.09% | 8.15% |
| **S2 transplanted cuff recording times (primary scenario)** | 5 min | Flagged | 225 | 87.89% | 1.95% | 10.16% |
| **S2 transplanted cuff recording times (primary scenario)** | 5 min | Unflagged | 383 | 3.85% | 67.95% | 28.20% |
| **S2 transplanted cuff recording times (primary scenario)** | 15 min | Flagged | 225 | 90.18% | 4.76% | 5.06% |
| **S2 transplanted cuff recording times (primary scenario)** | 15 min | Unflagged | 383 | 5.19% | 86.97% | 7.84% |
| S2 shifted (sensitivity analysis) | 5 min | Flagged | 225 | 87.54% | 1.72% | 10.75% |
| S2 shifted (sensitivity analysis) | 5 min | Unflagged | 383 | 3.81% | 66.99% | 29.20% |
| S2 shifted (sensitivity analysis) | 15 min | Flagged | 225 | 90.02% | 4.28% | 5.70% |
| S2 shifted (sensitivity analysis) | 15 min | Unflagged | 383 | 5.14% | 86.74% | 8.12% |
| S2b pressure-dependent sampling | 5 min | Flagged | 225 | 85.28% | 2.05% | 12.66% |
| S2b pressure-dependent sampling | 5 min | Unflagged | 383 | 3.35% | 59.45% | 37.19% |
| S2b pressure-dependent sampling | 15 min | Flagged | 225 | 87.28% | 5.71% | 7.01% |
| S2b pressure-dependent sampling | 15 min | Unflagged | 383 | 4.70% | 82.52% | 12.78% |
| S2c count-matched control for S2b | 5 min | Flagged | 225 | 87.89% | 3.95% | 8.16% |
| S2c count-matched control for S2b | 5 min | Unflagged | 383 | 3.12% | 83.27% | 13.61% |
| S2c count-matched control for S2b | 15 min | Flagged | 225 | 90.26% | 4.73% | 5.01% |
| S2c count-matched control for S2b | 15 min | Unflagged | 383 | 3.84% | 91.08% | 5.08% |
| S3 single gap, G = 5 | 5 min | Flagged | 225 | 98.73% | 0.73% | 0.54% |
| S3 single gap, G = 5 | 5 min | Unflagged | 383 | 0.65% | 96.73% | 2.62% |
| S3 single gap, G = 5 | 15 min | Flagged | 225 | 98.81% | 1.10% | 0.09% |
| S3 single gap, G = 5 | 15 min | Unflagged | 383 | 0.90% | 99.07% | 0.03% |
| S3 single gap, G = 10 | 5 min | Flagged | 225 | 97.42% | 0.06% | 2.52% |
| S3 single gap, G = 10 | 5 min | Unflagged | 383 | 0.44% | 76.39% | 23.17% |
| S3 single gap, G = 10 | 15 min | Flagged | 225 | 97.78% | 2.09% | 0.13% |
| S3 single gap, G = 10 | 15 min | Unflagged | 383 | 2.07% | 97.78% | 0.15% |
| S3 single gap, G = 20 | 5 min | Flagged | 225 | 93.74% | 0.00% | 6.26% |
| S3 single gap, G = 20 | 5 min | Unflagged | 383 | 0.35% | 0.00% | 99.65% |
| S3 single gap, G = 20 | 15 min | Flagged | 225 | 94.68% | 0.95% | 4.38% |
| S3 single gap, G = 20 | 15 min | Unflagged | 383 | 2.72% | 77.09% | 20.19% |

#### A13.3 Paired differences between 15- and 5-minute carry-forward (M3), all scenarios

Same masks; percentage points; computed within each bootstrap resample. By construction, the difference in the indeterminate proportion cannot be positive and the differences in the not-flagged-regardless and flagged proportions cannot be negative; the difference in the error rate among determinate classifications has no such guarantee and is given without an interval.

| Cohort | Scenario | Difference in indeterminate proportion (all eligible cases) | Difference in not-flagged-regardless proportion (reference-flagged cases) | Difference in flagged proportion (reference-unflagged cases) | Difference in error rate among determinate classifications |
|---|---|---|---|---|---|
| Confirmation cohort | S0 no masking | +0.00 (—†) | +0.00 (—†) | +0.00 (—†) | +0.00 |
| Confirmation cohort | S1 regular sampling, every 3 minutes | +0.00 (—†) | +0.00 (—†) | +0.00 (—†) | +0.00 |
| Confirmation cohort | S1 regular sampling, every 5 minutes | +0.00 (—†) | +0.00 (—†) | +0.00 (—†) | +0.00 |
| Confirmation cohort | **S2 transplanted cuff recording times (primary scenario)** | -12.45 (-13.63 to -11.29) | +1.97 (+1.32 to +2.70) | +1.10 (+0.79 to +1.45) | +1.09 |
| Confirmation cohort | S2 shifted (sensitivity analysis) | -13.68 (-14.99 to -12.48) | +2.33 (+1.58 to +3.23) | +1.25 (+0.94 to +1.64) | +1.29 |
| Confirmation cohort | S2b pressure-dependent sampling | -16.26 (-17.82 to -14.80) | +3.34 (+2.36 to +4.44) | +0.95 (+0.73 to +1.20) | +1.65 |
| Confirmation cohort | S2c count-matched control for S2b | -6.82 (-7.37 to -6.30) | +0.61 (+0.37 to +0.88) | +0.70 (+0.48 to +0.96) | +0.43 |
| Confirmation cohort | S3 single gap, G = 5 | -1.40 (-2.71 to -0.40) | +0.10 (+0.02 to +0.20) | +0.19 (+0.10 to +0.31) | +0.15 |
| Confirmation cohort | S3 single gap, G = 10 | -11.85 (-15.41 to -8.76) | +0.85 (+0.39 to +1.35) | +0.87 (+0.62 to +1.16) | +0.83 |
| Confirmation cohort | S3 single gap, G = 20 | -46.67 (-52.12 to -41.26) | +0.15 (+0.03 to +0.30) | +1.70 (+1.36 to +2.09) | +0.93 |
| Discovery cohort | S0 no masking | +0.00 (—†) | +0.00 (—†) | +0.00 (—†) | +0.00 |
| Discovery cohort | S1 regular sampling, every 3 minutes | +0.00 (—†) | +0.00 (—†) | +0.00 (—†) | +0.00 |

| Cohort | Scenario | Difference in indeterminate proportion (all eligible cases) | Difference in not-flagged-regardless proportion (reference-flagged cases) | Difference in flagged proportion (reference-unflagged cases) | Difference in error rate among determinate classifications |
| --- | --- | --- | --- | --- | --- |
| Discovery cohort | S1 regular sampling, every 5 minutes | +0.00 (—†) | +0.00 (—†) | +0.00 (—†) | +0.00 |
| Discovery cohort | **S2 transplanted cuff recording times (primary scenario)** | -12.80 (-14.36 to -11.20) | +1.05 (+0.50 to +1.74) | +1.06 (+0.68 to +1.47) | +0.68 |
| Discovery cohort | S2 shifted (sensitivity analysis) | -13.31 (-14.97 to -11.64) | +1.16 (+0.51 to +1.96) | +0.90 (+0.60 to +1.21) | +0.64 |
| Discovery cohort | S2b pressure-dependent sampling | -15.08 (-17.17 to -13.01) | +1.83 (+0.96 to +2.91) | +1.02 (+0.72 to +1.31) | +1.25 |
| Discovery cohort | S2c count-matched control for S2b | -6.31 (-6.97 to -5.66) | +0.35 (+0.14 to +0.61) | +0.67 (+0.40 to +0.97) | +0.35 |
| Discovery cohort | S3 single gap, G = 5 | -1.16 (-2.71 to -0.08) | +0.18 (+0.00 to +0.47) | +0.10 (+0.01 to +0.22) | +0.14 |
| Discovery cohort | S3 single gap, G = 10 | -8.55 (-12.44 to -5.01) | +0.58 (+0.04 to +1.56) | +1.07 (+0.69 to +1.49) | +0.82 |
| Discovery cohort | S3 single gap, G = 20 | -42.75 (-49.65 to -35.84) | +0.00 (—†) | +1.62 (+1.18 to +2.09) | +0.81 |
| VitalDB | S0 no masking | +0.00 (—†) | +0.00 (—†) | +0.00 (—†) | +0.00 |
| VitalDB | S1 regular sampling, every 3 minutes | +0.00 (—†) | +0.00 (—†) | +0.00 (—†) | +0.00 |
| VitalDB | S1 regular sampling, every 5 minutes | +0.00 (—†) | +0.00 (—†) | +0.00 (—†) | +0.00 |
| VitalDB | **S2 transplanted cuff recording times (primary scenario)** | -14.71 (-15.71 to -13.71) | +2.81 (+2.09 to +3.61) | +1.35 (+1.08 to +1.62) | +1.40 |
| VitalDB | S2 shifted (sensitivity analysis) | -15.15 (-16.16 to -14.12) | +2.56 (+1.87 to +3.33) | +1.33 (+1.10 to +1.56) | +1.28 |
| VitalDB | S2b pressure-dependent sampling | -17.47 (-18.47 to -16.45) | +3.65 (+2.80 to +4.58) | +1.35 (+1.13 to +1.58) | +1.68 |
| VitalDB | S2c count-matched control for S2b | -6.54 (-6.93 to -6.17) | +0.78 (+0.54 to +1.05) | +0.73 (+0.57 to +0.89) | +0.52 |
| VitalDB | S3 single gap, G = 5 | -1.79 (-2.66 to -1.01) | +0.37 (+0.22 to +0.54) | +0.25 (+0.15 to +0.35) | +0.28 |
| VitalDB | S3 single gap, G | -15.38 (-17.89 | +2.03 (+1.36 | +1.62 (+1.37 | +1.72 |

| Cohort | Scenario | Difference in indeterminate proportion (all eligible cases) | Difference in not-flagged-regardless proportion (reference-flagged cases) | Difference in flagged proportion (reference-unflagged cases) | Difference in error rate among determinate classifications |
| --- | --- | --- | --- | --- | --- |
| | = 10 | to -12.76) | to +2.81) | to +1.90) | |
| VitalDB | S3 single gap, G = 20 | -50.75 (-54.40 to -47.15) | +0.95 (+0.64 to +1.31) | +2.37 (+2.07 to +2.67) | +1.77 |

#### A13.4 Panel B: sensitivity of the real records to the carry-forward limit

Registered specification combination, all cases, no reference value. With the registered 5-minute limit as the base, transitions are counted case by case at every other limit, with the two directions counted separately. These counts show how many classifications depend on the limit; they do not show whether the added classifications are correct.

##### Confirmation cohort

*Classification at each limit (cases)*

| Subset | Carry-forward limit | Cases | Flagged | Not flagged regardless | Indeterminate |
| --- | --- | --- | --- | --- | --- |
| Arterial-line cases | 1 min | 534 | 229 | 44 | 261 |
| Arterial-line cases | 2 min | 534 | 237 | 114 | 183 |
| Arterial-line cases | 3 min | 534 | 242 | 181 | 111 |
| Arterial-line cases | 5 min | 534 | 248 | 245 | 41 |
| Arterial-line cases | 10 min | 534 | 248 | 270 | 16 |
| Arterial-line cases | 15 min | 534 | 248 | 280 | 6 |
| Other cases | 1 min | 1,156 | 29 | 0 | 1,127 |
| Other cases | 2 min | 1,156 | 129 | 1 | 1,026 |
| Other cases | 3 min | 1,156 | 197 | 69 | 890 |
| Other cases | 5 min | 1,156 | 240 | 635 | 281 |
| Other cases | 10 min | 1,156 | 256 | 832 | 68 |
| Other cases | 15 min | 1,156 | 262 | 848 | 46 |

*Case-by-case transitions (5-minute limit as base)*

| Subset | Carry-forward limit | Cases | Indeterminate → flagged | Indeterminate → not flagged regardless | Flagged → indeterminate | Not flagged regardless → indeterminate | Flagged → not flagged regardless | Not flagged regardless → flagged | Unchanged |
|---|---|---|---|---|---|---|---|---|---|
| Arterial-line cases | 1 min | 534 | 0 | 0 | 19 | 201 | 0 | 0 | 314 |
| Arterial-line cases | 2 min | 534 | 0 | 0 | 11 | 131 | 0 | 0 | 392 |
| Arterial-line cases | 3 min | 534 | 0 | 0 | 6 | 64 | 0 | 0 | 464 |
| Arterial-line cases | 10 min | 534 | 0 | 25 | 0 | 0 | 0 | 0 | 509 |
| Arterial-line cases | 15 min | 534 | 0 | 35 | 0 | 0 | 0 | 0 | 499 |
| Other cases | 1 min | 1,156 | 0 | 0 | 211 | 635 | 0 | 0 | 310 |
| Other cases | 2 min | 1,156 | 0 | 0 | 111 | 634 | 0 | 0 | 411 |
| Other cases | 3 min | 1,156 | 0 | 0 | 43 | 566 | 0 | 0 | 547 |
| Other cases | 10 min | 1,156 | 16 | 197 | 0 | 0 | 0 | 0 | 943 |
| Other cases | 15 min | 1,156 | 22 | 213 | 0 | 0 | 0 | 0 | 921 |

#### Discovery cohort

##### *Classification at each limit (cases)*

| Subset | Carry-forward limit | Cases | Flagged | Not flagged regardless | Indeterminate |
|---|---|---|---|---|---|
| Arterial-line cases | 1 min | 320 | 168 | 15 | 137 |
| Arterial-line cases | 2 min | 320 | 176 | 46 | 98 |
| Arterial-line cases | 3 min | 320 | 178 | 87 | 55 |
| Arterial-line cases | 5 min | 320 | 181 | 113 | 26 |
| Arterial-line cases | 10 min | 320 | 182 | 134 | 4 |
| Arterial-line cases | 15 min | 320 | 183 | 137 | 0 |
| Other cases | 1 min | 410 | 12 | 0 | 398 |
| Other cases | 2 min | 410 | 42 | 0 | 368 |
| Other cases | 3 min | 410 | 67 | 23 | 320 |
| Other cases | 5 min | 410 | 84 | 218 | 108 |
| Other cases | 10 min | 410 | 88 | 298 | 24 |
| Other cases | 15 min | 410 | 89 | 304 | 17 |

##### *Case-by-case transitions (5-minute limit as base)*

| Subset | Carry-forward limit | Cases | Indeterminate → flagged | Indeterminate → not flagged regardless | Flagged → indeterminate | Not flagged regardless → indeterminate | Flagged → not flagged regardless | Not flagged regardless → flagged | Unchanged |
|---|---|---|---|---|---|---|---|---|---|
| Arterial-line cases | 1 min | 320 | 0 | 0 | 13 | 98 | 0 | 0 | 209 |
| Arterial-line cases | 2 min | 320 | 0 | 0 | 5 | 67 | 0 | 0 | 248 |
| Arterial-line cases | 3 min | 320 | 0 | 0 | 3 | 26 | 0 | 0 | 291 |
| Arterial-line cases | 10 min | 320 | 1 | 21 | 0 | 0 | 0 | 0 | 298 |
| Arterial-line cases | 15 min | 320 | 2 | 24 | 0 | 0 | 0 | 0 | 294 |
| Other cases | 1 min | 410 | 0 | 0 | 72 | 218 | 0 | 0 | 120 |
| Other cases | 2 min | 410 | 0 | 0 | 42 | 218 | 0 | 0 | 150 |
| Other cases | 3 min | 410 | 0 | 0 | 17 | 195 | 0 | 0 | 198 |
| Other cases | 10 min | 410 | 4 | 80 | 0 | 0 | 0 | 0 | 326 |
| Other cases | 15 min | 410 | 5 | 86 | 0 | 0 | 0 | 0 | 319 |

#### VitalDB

##### *Classification at each limit (cases)*

| Subset | Carry-forward limit | Cases | Flagged | Not flagged regardless | Indeterminate |
| --- | --- | --- | --- | --- | --- |
| Arterial-line cases | 1 min | 745 | 283 | 155 | 307 |
| Arterial-line cases | 2 min | 745 | 289 | 226 | 230 |
| Arterial-line cases | 3 min | 745 | 291 | 265 | 189 |
| Arterial-line cases | 5 min | 745 | 293 | 322 | 130 |
| Arterial-line cases | 10 min | 745 | 298 | 427 | 20 |
| Arterial-line cases | 15 min | 745 | 298 | 443 | 4 |
| Other cases | 1 min | 618 | 42 | 0 | 576 |
| Other cases | 2 min | 618 | 136 | 1 | 481 |
| Other cases | 3 min | 618 | 178 | 67 | 373 |
| Other cases | 5 min | 618 | 182 | 264 | 172 |
| Other cases | 10 min | 618 | 186 | 389 | 43 |
| Other cases | 15 min | 618 | 186 | 426 | 6 |

##### *Case-by-case transitions (5-minute limit as base)*

| Subset | Carry-forward limit | Cases | Indeterminate → flagged | Indeterminate → not flagged regardless | Flagged → indeterminate | Not flagged regardless → indeterminate | Flagged → not flagged regardless | Not flagged regardless → flagged | Unchanged |
|---|---|---|---|---|---|---|---|---|---|
| Arterial-line cases | 1 min | 745 | 0 | 0 | 10 | 167 | 0 | 0 | 568 |
| Arterial-line cases | 2 min | 745 | 0 | 0 | 4 | 96 | 0 | 0 | 645 |
| Arterial-line cases | 3 min | 745 | 0 | 0 | 2 | 57 | 0 | 0 | 686 |
| Arterial-line cases | 10 min | 745 | 5 | 105 | 0 | 0 | 0 | 0 | 635 |
| Arterial-line cases | 15 min | 745 | 5 | 121 | 0 | 0 | 0 | 0 | 619 |
| Other cases | 1 min | 618 | 0 | 0 | 140 | 264 | 0 | 0 | 214 |
| Other cases | 2 min | 618 | 0 | 0 | 46 | 263 | 0 | 0 | 309 |
| Other cases | 3 min | 618 | 0 | 0 | 4 | 197 | 0 | 0 | 417 |
| Other cases | 10 min | 618 | 4 | 125 | 0 | 0 | 0 | 0 | 489 |
| Other cases | 15 min | 618 | 4 | 162 | 0 | 0 | 0 | 0 | 452 |

##### A13.5 S2 by the longest gap after masking (per masked replicate; descriptive, no intervals)

The longest time between adjacent retained readings in the monitoring period of each S2 replicate, including the time from the start of the period to the first reading and from the last reading to its end.

| Cohort | Longest gap, min | Carry-forward limit | Masked replicates | Cases | Reference-flagged replicates: not flagged regardless | Reference-unflagged replicates: flagged | Indeterminate | Error rate among determinate classifications |
|---|---|---|---|---|---|---|---|---|
| Confirmation cohort | ≤5 | 5 min | 5,027 | 297 | 3.51% of 1,851 | 4.75% of 3,176 | 2.2% | 4.39% |
| Confirmation cohort | >5 and ≤10 | 5 min | 13,796 | 298 | 0.91% of 6,017 | 4.50% of 7,779 | 14.6% | 3.44% |
| Confirmation cohort | >10 | 5 min | 4,719 | 298 | 0.28% of 2,165 | 3.09% of 2,554 | 55.9% | 4.08% |
| Confirmation cohort | ≤5 | 15 min | 5,027 | 297 | 3.51% of 1,851 | 4.75% of 3,176 | 2.2% | 4.39% |
| Confirmation cohort | >5 and ≤10 | 15 min | 13,796 | 298 | 3.52% of 6,017 | 5.37% of 7,779 | 3.2% | 4.72% |
| Confirmation cohort | >10 | 15 min | 4,719 | 298 | 2.17% of 2,165 | 6.23% of 2,554 | 26.9% | 5.97% |
| Discovery cohort | ≤5 | 5 min | 4,050 | 178 | 2.02% of 1,735 | 4.36% of 2,315 | 2.2% | 3.43% |
| Discovery cohort | >5 and ≤10 | 5 min | 11,915 | 178 | 0.78% of 5,931 | 4.75% of 5,984 | 13.9% | 3.22% |
| Discovery cohort | >10 | 5 min | 4,327 | 178 | 0.00% of 2,366 | 3.37% of 1,961 | 51.1% | 3.12% |
| Discovery cohort | ≤5 | 15 min | 4,050 | 178 | 2.02% of 1,735 | 4.36% of 2,315 | 2.2% | 3.43% |
| Discovery cohort | >5 and ≤10 | 15 min | 11,915 | 178 | 2.24% of 5,931 | 5.25% of 5,984 | 2.4% | 3.84% |
| Discovery cohort | >10 | 15 min | 4,327 | 178 | 0.76% of 2,366 | 7.39% of 1,961 | 22.6% | 4.87% |
| VitalDB | ≤5 | 5 min | 6,321 | 608 | 4.60% of 2,259 | 4.01% of 4,062 | 2.7% | 4.34% |
| VitalDB | >5 and ≤10 | 5 min | 15,869 | 608 | 1.56% of 5,889 | 4.01% of 9,980 | 17.1% | 3.74% |
| VitalDB | >10 | 5 min | 5,170 | 606 | 0.05% of 1,977 | 3.13% of 3,193 | 57.9% | 4.65% |
| VitalDB | ≤5 | 15 min | 6,321 | 608 | 4.60% of 2,259 | 4.01% of 4,062 | 2.7% | 4.34% |
| VitalD | >5 | 15 min | 15,86 | 608 | 5.16% of 5,889 | 4.91% of 9,980 | 3.5% | 5.18% |

| Cohort | Longest gap, min | Carry-forward limit | Masked replicates | Cases | Reference-flagged replicates: not flagged regardless | Reference-unflagged replicates: flagged | Indeterminate | Error rate among determinate classifications |
| --- | --- | --- | --- | --- | --- | --- | --- | --- |
| B | and ≤10 | | 9 | | | | | |
| VitalDB | >10 | 15 min | 5,170 | 606 | 3.74% of 1,977 | 7.58% of 3,193 | 22.1% | 7.84% |

#### A13.6 Run record and comparison of the two independent runs

Two independent runs (`R/U44_run.sh formal`): the first run started; the second started after the first had read the case pool; each run used one process, batches of 50 cases and, on restart from a checkpoint, the random-number state stored with the last completed batch. Run times vary with the state of the computer and are not part of the comparison.

*Each attempt (exit code 0 = completed; any other non-zero exit code = a random error of the local R, resumed from a checkpoint; new checkpoints = checkpoint files written by that attempt)*

| Run | Attempt | Start | End | Time, min | Exit code | New checkpoints |
|---|---|---|---|---|---|---|
| run1 | 1 | 2026-11-01 16:26:39 | 2026-11-01 19:25:34 | 179 | 0 | 479 |
| run2 | 1 | 2026-11-01 17:42:47 | 2026-11-01 20:45:07 | 182 | 0 | 479 |

- Retries and restarts: run 1, 1 attempt; run 2, 1 attempt; failed attempts: 0 (reasons in the log of each attempt, `output_safe/U44_runs/logs/`).

*Time and peak memory of each step (steps recorded in the last attempt; on restart from a checkpoint, completed steps count only the time to read them back; peak = maximum memory used by R according to gc)*

| Step | Run 1: time, min | Peak, MB | Run 2: time, min | Peak, MB |
| --- | --- | --- | --- | --- |
| Reading the three study cohorts (with Panel B) | 20.8 | 835 | 21.8 | 835 |
| Reading the case pool | 35.7 | 643 | 37.0 | 643 |
| C S0 | 0.0 | 459 | 0.0 | 459 |
| C S1 | 0.1 | 809 | 0.1 | 809 |
| C S2 | 0.5 | 927 | 0.5 | 927 |
| C S2s | 0.4 | 886 | 0.4 | 886 |
| C S2b | 3.8 | 1096 | 4.2 | 1096 |
| C S2c | 0.4 | 1049 | 0.4 | 1049 |
| C S3 | 3.6 | 1254 | 4.0 | 1254 |
| C S4 | 26.5 | 1302 | 28.4 | 1302 |
| R0 S0 | 0.0 | 602 | 0.0 | 602 |
| R0 S1 | 0.1 | 1009 | 0.1 | 1009 |
| R0 S2 | 0.4 | 1302 | 0.4 | 1302 |
| R0 S2s | 0.3 | 1267 | 0.4 | 1267 |
| R0 S2b | 3.3 | 1531 | 3.5 | 1531 |
| R0 S2c | 0.3 | 1517 | 0.4 | 1517 |
| R0 S3 | 3.3 | 1793 | 3.4 | 1793 |
| R0 S4 | 25.2 | 1829 | 24.4 | 1829 |
| VDB S0 | 0.0 | 726 | 0.0 | 726 |
| VDB S1 | 0.2 | 1031 | 0.2 | 1031 |
| VDB S2 | 0.6 | 1727 | 0.5 | 1727 |
| VDB S2s | 0.5 | 1828 | 0.5 | 1828 |
| VDB S2b | 4.7 | 1829 | 4.5 | 1829 |
| VDB S2c | 0.5 | 1786 | 0.5 | 1780 |
| VDB S3 | 2.9 | 1829 | 3.0 | 1815 |
| VDB S4 | 21.0 | 1832 | 19.6 | 1830 |

- The SHA-256 of the 72 mask-table and result files (`hashes.txt`) were identical in the two runs.
- The report and its exact-count version were byte-identical from the second line on (the first line names the run).
- SHA-256 of the mask-table and result files (`derived_local/U44/<run>/<cohort>/csv/`, not in git):

```
ba0d166289ee690de1fd7e90d3eead3353062aa46942e6acc807bfdfc0ea3554  C/mask_S0.csv  rows=298
de6899154927a147c5f9ffb7352d52027754b4b458af9a189217961011804554  C/mask_S1.csv  rows=2384
2400a2394f1c4259499c471fc6966a5e63a4d1092916fb8e9b92929916090bd2  C/mask_S2.csv  rows=23542
```

```
2400a2394f1c4259499c471fc6966a5e63a4d1092916fb8e9b92929916090bd2  C/mas
k_S2s.csv  rows=23542
7d524e6edfa2205ee910258af28fa8ad93be6fbe977f8eddca0df0cb81952816  C/mas
k_S2b.csv  rows=2157751
8acb0f534fab0fba154a28a570ffaab60406d07b0afcbcdfc7d5b58b5ad2feb8  C/mas
k_S2c.csv  rows=23542
19e55191286c4dbb30132a0e9d1515adf8b91bc631a5317f6fa4cd46122cf233  C/mas
k_S3.csv  rows=70626
a1f528d0b39da608f6122c281bcadef4f214c255321e02ae6abcb2fb51449447  C/res
_S0.csv  rows=1788
53aa708cc41cec35e95c56b8722177c08da4ff9f7ba128cc4a4471051046de08  C/res
_S1.csv  rows=14304
abc0c5ea7aa31bb731cfe01b7ff08a013f0f6875d60602b0d6bfb6101642ddf3  C/res
_S2.csv  rows=141252
0d6499fec423448b907128012c6e0b8104bc7fe6e291e3a9e8e373c56ae3c7c2  C/res
_S2s.csv  rows=141252
e4291bf5dd15dc8d4284536e6bc7eb4ba65a94465a63f6cfb6f5ac3a18855e27  C/res
_S2b.csv  rows=141252
b5d069fce81f05f41c05641d6ae2f14fae4d1f0c5c1bad6612c29c3fac7ae842  C/res
_S2c.csv  rows=141252
4a7799a23912e3d9bf50639784ae1a271ac1c7967574b37691c1d6f4a1214569  C/res
_S3.csv  rows=423756
292545a8123e8b8171d958c250b77bd5fd7c7e0408cb5bf4bb24b3328fd566c2  C/own
_S0.csv  rows=298
16567291eb2a4c172d178d72b2c126a475305401ec3c78a811195669df7b83ce  C/own
_S1.csv  rows=2384
6751d6e76d2a18fa3dc1bb61ccc01cc16a5a98a8df1808d345bd114dab62693e  C/own
_S2.csv  rows=23542
4d08d85a1bf7646cd063f12d9052aa185897dc68699eef3456a022753d0b6a61  C/own
_S2s.csv  rows=23542
d2829846466a813a7a713ffe11e9795bfdb1aa3aad824c8945063de6f1549499  C/own
_S2b.csv  rows=23542
25c705df9488378cc08ef2cf788deab2fdeaffbc95b39d7a01be4320d9c5a8bd  C/own
```

```
_S2c.csv  rows=23542
7206101fabaec9d20270c1dfe67630033e098e70ecb5e34808284a7ea889b74a  C/own
_S3.csv  rows=70626
351ba67185d66699c8c7452f440826e2a296fb15f3ad95ea065b510b22599ce8  C/res
_S4.csv  rows=127
72cbe3923310dd556657e39a3c31a0300897252fdc90eaeb42e34f559596c501  C/sto
ps_S2b.csv  rows=23542
6e3a336ab0e23c7ef5318dc2f31e7890337647e5b996156d9845af20f0c1ecd3  C/pan
elB.csv  rows=10140
99114064cf3277acd35cd35feea4af09217edeacb7fb55229ea4236223190b73  R0/ma
sk_S0.csv  rows=178
4066c41f40d8a710cb825e320867965c8867003a7e96fa628ca2b45e715cfa79  R0/ma
sk_S1.csv  rows=1424
f5fe1c392ff9ff8a85736e826c12782384f2c16fe54600ca6b10d27ad97d9339  R0/ma
sk_S2.csv  rows=20292
f5fe1c392ff9ff8a85736e826c12782384f2c16fe54600ca6b10d27ad97d9339  R0/ma
sk_S2s.csv  rows=20292
9cdbf4bb8060abde162b24713eff6c8663f0871b5fee2b00e8eb88110d0f030a  R0/ma
sk_S2b.csv  rows=2076998
681a559afa90680dd42c18c342c49853b7028139f7845c2fbed46cdb3d313f07  R0/ma
sk_S2c.csv  rows=20292
fc9113752404404e8637d9c5e11f5e941e4eacd6c3e992edab17fe1ddee24d8f  R0/ma
sk_S3.csv  rows=60876
713ec431cf156126d4958870a6bc175a911f545c5bb23401a11c03e566f53615  R0/re
s_S0.csv  rows=1068
30929ba8499d780752bb40cb6a91321de3be3d8040d4d235f06d613d2ed4e3f7  R0/re
s_S1.csv  rows=8544
b1b3be154759153182d008d9a9b667d5ff2701c43525fa71e6f77d2397746b81  R0/re
s_S2.csv  rows=121752
316ea31f7e14e53f3f934ac23894ec1b5257b66ccda8b82a6b4f6f8d412c21ef  R0/re
s_S2s.csv  rows=121752
d3cb1128745a7adb13dc1c72a51315e0b1610cdbec02f18549b12404c2a0fa37  R0/re
s_S2b.csv  rows=121752
```

```
597b4bb3579b091a3ede15b67b5c4cc796464ab303fc3b78040a10b23e8349de  R0/re
s_S2c.csv  rows=121752
d7c6e8dd4a3ab900b5cc0e9926a6ec6f19c01a8936ce1987f6d766af5b3c83cb  R0/re
s_S3.csv  rows=365256
6757373ef9f0e2101b417f803111d3c8e4a5214f35aaf07b8ce3627d56d2bf27  R0/ow
n_S0.csv  rows=178
46b7b0eb359b69dad140d314cebcd070ce3b3a43e40d28d204f681e161b37e85  R0/ow
n_S1.csv  rows=1424
c6fbe4f5938e81263f0552fd3f64dbb5fa59d1e5d0ec52d7977e6d726bbfadb8  R0/ow
n_S2.csv  rows=20292
2bba53f68a2793842d079c2a46a80bb5620d826b27c371828737d83b47cd70a3  R0/ow
n_S2s.csv  rows=20292
550bb2c42c46a158370709ff131bb87131fe9a19608ea244b439c43a78d1c2f8  R0/ow
n_S2b.csv  rows=20292
8e1e1eb9f685f8be6b21d8ad3f3990b78623ffa60ec5c15dfe557b544795bd84  R0/ow
n_S2c.csv  rows=20292
a418dfa9a465a1a70bd595248df5c65a8ea7d2feaf62a5cd5bce761e85aaba46  R0/ow
n_S3.csv  rows=60876
773e48645a8296ff131fe432f450e11a5975abfc196e23f40551f0d6a44e7eea  R0/re
s_S4.csv  rows=88
fc9bbf09d408f6a59a46900336c308e77fff6aa64b2b7706aeb8fb96e6f4f7c4  R0/st
ops_S2b.csv  rows=20292
1df734aae8f3e26c773f472c0a86b12a188eb99d3c9baa16384d0f85ef177ea1  R0/pa
nelB.csv  rows=4380
b4f251878e24ac7ea13ee8a72deab6ba6ea130ddc433905f9aedd448f157304c  VDB/m
ask_S0.csv  rows=608
300814d71bd499346ecd9385d7449d0265bd528f35f7a14e68f38d9809988ed4  VDB/m
ask_S1.csv  rows=4864
f64459b27c90eba9ec073dd6fa630667a1ab6148c430073142e37fd4f5a1816c  VDB/m
ask_S2.csv  rows=27360
f64459b27c90eba9ec073dd6fa630667a1ab6148c430073142e37fd4f5a1816c  VDB/m
ask_S2s.csv  rows=27360
5bbfd42e07ebfc8a505d028c79710022c63508149c86ead39a9e56ae9a77e77a  VDB/m
```

```
ask_S2b.csv  rows=1775215
859d39e36c708b5bfc1edd05bff0ed3f965bea4d4ce70a71a35852097acb8a61  VDB/m
ask_S2c.csv  rows=27360
3985a7e279d1d72284d655363c004aef2b34ffb6312c879d487d72db3871f796  VDB/m
ask_S3.csv  rows=82080
ffcbb4b935c9894c29aef84685508a1de68de51c0379ffc21bc79293288fc95e  VDB/r
es_S0.csv  rows=3648
54a87fc080de2efea59b234276f5fff2631efd44efff30cdf9f9cb29081d9630  VDB/r
es_S1.csv  rows=29184
6893c442cdccfb0408261b5dc23505807c52e89e4d20275f84c01d53b03fdbfd  VDB/r
es_S2.csv  rows=164160
a6d645936c3bb57a51094424dbab9ec2eb50abd3b038b8f61e736407966c6742  VDB/r
es_S2s.csv  rows=164160
e2c57a4010f8a4487b719d96ef2889c8b0ae5ad1c8ca5a0ea7ebcdf68da5ce55  VDB/r
es_S2b.csv  rows=164160
3ad7abd20d9b9c3f82d47975133f66242bc4882038b734b5d45ecc5f7dcc0cbf  VDB/r
es_S2c.csv  rows=164160
6e9678b556227a73f19743a6b9522adde22b681a06ffeec5dcd21d9bd3a99605  VDB/r
es_S3.csv  rows=492480
2f8429738b1a574afeefc57054aa031f13e388d3ebd5189c40e12bd85ebdf2b1  VDB/o
wn_S0.csv  rows=608
5d795129fc0181b2193c9fd70bc9da94d3843dba1d59a364ccb6967bf1fc574e  VDB/o
wn_S1.csv  rows=4864
d219492d180e6404cffc2704165fcdce11fa9628f9adbce5dfaf6980300f0594  VDB/o
wn_S2.csv  rows=27360
2811922c54c6a613a80f19150e5fd0bf4333ce841f851b989bb3beeea17b9ff0  VDB/o
wn_S2s.csv  rows=27360
807415da8d7c9f1e6ece3aed01e0e52af2c07ebfd0c8ed6f9083e544b0c79e88  VDB/o
wn_S2b.csv  rows=27360
6ec001af8a66b8f71979856051bf42caeae0c527d48ffbdf687a907f1437876b  VDB/o
wn_S2c.csv  rows=27360
a55caf9308dbbadcfee33259559ee78ab07ccc8caa12fa3d54394afd5365fcfd  VDB/o
wn_S3.csv  rows=82080
```

```
c2b802536ebe01a392fdef1223326acff44c995bcc31562ee09c4c2a4ee48c4e  VDB/res_S4.csv  rows=225
f3b6acbde6a8c7e4200a8c10cc50c16cea8560e1b41b3d5ac826fba93afbed42  VDB/stops_S2b.csv  rows=27360
c86f4010cee772367c5a8c8028096f08d1eeeb68ea0d60ee0249b1b7ae470b16  VDB/panelB.csv  rows=8178
```

#### A13.7 Implementation choices

Choices made while implementing the plan where its text was not specific, as recorded during development and adopted before the plan was frozen (items 1 to 25, from the synthetic-data development and the development-set trial; plan version 7 adopted them) and before the formal runs (items U1 to U19). Translated from the Chinese decision records of U44a and U44b (section 3), repository folder `manuscript/v4_input/`, without change.

##### A. Choices that affect the definition of results

1. The S0 identity check (H = Href, U = 0) holds only with limits of 2 minutes or more. Eligible cases may have adjacent arterial readings 2 minutes apart (R1, extended for 2 minutes, still covers fully; in U43 about 1–2% of intervals were 2 minutes), so with a 1-minute limit such cases have $U > 0$ and $H \le Href$ in S0 as well. The identity check is used at limits of 2, 3, 5, 10 and 15 minutes; at 1 minute S0, like the other scenarios, is checked only for coverage. Synthetic test 3 uses series with a reading every minute and holds at all six limits; test 2 includes 2-minute intervals and has 100% coverage at 1 minute.
2. S1 is split into two sub-scenarios: every 3 minutes (3 starts) and every 5 minutes (5 starts), each averaged over its starts. Sampling times = start of the monitoring period + start offset + j × step (not beyond the end of the period), taking the value of R1 at that time (`sample_snapshots`).
3. In S2, the required length = end of the monitoring period − ⌊start of the reference specification window⌋ (minutes). Candidates are donors with a window at least as long as the required length, taken in increasing order of (window length −

required length), the first 200, ties broken by donor identifier; if there is none, the 200 longest windows.

4. The S2 shift δ is drawn uniformly in whole minutes from 0 to ⌊donor window length − required length⌋, using the same donor as S2 in each replicate; δ = 0 if the donor window is shorter than the required length. Reference minute = ⌊reference specification start⌋ + (donor minute − ⌊donor specification start⌋) − δ.
5. S2b: donor intervals come from the donor's cuff values within its specification window (`m_points`, one value per minute), with the category of the value at the start of the interval; the censored interval c = (end of the donor window − last cuff value) / 60 minutes, not necessarily whole; "fewer than 3" includes the censored interval; on redrawing, only intervals strictly longer than c are eligible (an interval of the same length as c is excluded, matching the Kaplan–Meier convention that a censored case is still at risk at the time of an event, and synthetic test 16 checks this); after drawing another censored interval c′, redrawing continues among intervals longer than c′; once the pooled set is used, the rest of that draw stays in the pooled set; sampling stops at the end of the monitoring period, and times at or after it are not kept; the pooled distribution is all intervals of the same category (censored included) in all cases of the source of missingness patterns, as defined in U43, and was computed from the real data in the development-set trial.
6. n of S2c = the number of readings of the matching S2b replicate within the monitoring period (including the first).
7. S3 starts are whole minutes in [start of the monitoring period, end − G], so that the whole gap lies in the period. The other reading would allow the gap to run beyond the end (so that less time is removed).
8. S4 is used only for reference-flagged cases (Href > 15), with starts at every whole minute in [start, end − G] and a 5-minute limit; it returns the shortest G that makes the case not flagged regardless, and the earliest start for that G; cases not flipped within 30 minutes are recorded as not flipped. Whether S4 should also be run for Href ≥ 15 was left to the plan (it was not).
9. Carried-forward minutes = covered minutes − retained readings. At any limit (1 minute or more), each reading covers its own minute.

10. "Error rate among determinate classifications" = the sum over cases of the proportion of wrong classifications divided by the sum over cases of the proportion of determinate classifications (a ratio of proportions; each case first averaged over its replicates).
11. Monte Carlo standard error of the proportion of reference-flagged cases classified as not flagged regardless: $MCSE = \sqrt{(\Sigma\, s_i^2 / R_i)} / n$, where $s_i^2$ is the variance between the replicates of case i.
12. Reweighting: the 3 knots of the restricted cubic spline at the 10th, 50th and 90th percentiles (Harrell's default), with `Hmisc::rcspline.eval`; "full-resolution specification classification (three states)" = the three-state classification of the case under the registered specification combination (full resolution, 5-minute limit); weights are given only to eligible cases (1 / probability of eligibility).

#### B. Choices that affect only the implementation

13. Derivation of the seeds: mask tables `set.seed(20261101 + scenario number)`, with S2 = 1, S2b = 2 and S3 = 3 (S0, S1 and S2c use no random numbers); within a scenario, draws follow the order of sorted case identifiers and increasing replicate number; S2 draws R donors first and then the δ of each replicate in turn.
14. SHA-256 of the mask tables: each parameter table is written as a CSV file with LF line endings by `data.table::fwrite`, and its SHA-256 is computed.
15. Synthetic test 10 uses one worker process (at most two R processes at the time: one main process and one worker). The code supports several workers, and results are combined in the order of the carry-forward limits, independent of the number of processes.
16. The loops of the redrawing and of S2b use plain vectors (commit 68522d7): the local R occasionally failed with internal errors on many calls of `[.data.table`. With vectors, the use of random numbers and the results are unchanged.
17. Panel B (M4) needs the registered specification combination of all cases of the three study cohorts recomputed at different limits (directly with the frozen `m_run`); no separate function was written during development, and this was left to the formal driver.

18. The formal driver `R/U44_run.R` was not written during development; it was left until after freezing.

##### C. Points of the plan text that might need clarification (not affecting the implementation)

19. Section 3, "if S2 has no sampling time within the monitoring period, the start of the period": S2b now shares the donor with S2, and the readings of S2 may all fall outside the monitoring period (for example with a very sparse donor). S2b then starts at the start of the period and still uses the donor's intervals. This is consistent with the plan; it is noted only because in such a replicate the S2 mask is entirely unknown while S2b has readings.
20. Section 4, "S2b and S2c: report the mean number of readings per case, alongside S2": the number of readings of S2 is counted as the readings retained within the monitoring period.

##### D. Findings of the development-set trial to be decided in the formal runs

21. Memory: the formal runs should process cases in batches or run in a single process. On the development set, the peak memory of one scenario expanded at once was only a few hundred MB above the resident part (about 0.5 GB); extrapolated to the formal runs, one scenario of one cohort expanded at once needed about 6–8 GB in a single process, the largest step being the generation of the mask tables (the stepwise sampling of S2b and the expansion of S2), so two processes in parallel would approach the whole memory of the computer (15.6 GB). Batches of cases (for example 50 per batch) were proposed, with results combined in batch order; because the functions are already independent by case, batching changes no result, provided the random-number stream is derived in a fixed order (item 13).
22. Time: the extrapolated single-process computing time was about 2.1 hours for the confirmation cohort, 2.0 hours for the discovery cohort and 1.7 hours for VitalDB, about 6 hours in total, plus about 30 minutes to read the case pool once; it came

mainly from the generation of the mask tables (S2b is a stepwise sampling loop in R) and from S4. The R rule (79, 114 and 45) is feasible in time.

23. Eligibility in the development set: 57 of 100 cases (most of the ineligible had U_R1 > 0). The eligible numbers in the study cohorts are unchanged from U43 (298, 178 and 608).
24. Reference cases with fewer than 200 candidate donors: 47 in the confirmation cohort, 51 in the discovery cohort and fewer than 11 in VitalDB; none had zero candidates, so the rule for "none at all" is not used in the formal runs. Following plan version 6, all candidates are used when there are fewer than 200, and the number of such cases and the smallest number of candidates are reported.
25. Adjacent identical values among the cuff values of the source of missingness patterns: 7.8% (first 15 minutes 4.6%, middle 8.3%, last 15 minutes 7.5%). Following plan version 6, this is reported alongside the 0.0% in VitalDB and does not change the design.

#### Choices of the formal driver (U44b)

##### *A. Choices that affect the reported content*

- U1. Seeds of the bootstrap: `set.seed(20261102)` once per cohort (appendix item 13); first the 2,000 sets of counts of the patients of the eligible reference cases, and then, continuing the same random-number stream, the 2,000 sets of the patients of the reweighting model population. All measures of eligible cases share the first, and the reweighting uses the second.
- U2. Model population of the reweighting: arterial-line cases with at least 2 arterial readings in the specification window (a defined monitoring period, so that log monitoring period is finite); other arterial-line cases are not in the model and are counted. The spline knots are recomputed on the resampled data in each bootstrap resample, with the same change to log(1 + minutes) if they are not distinct; the numbers of resamples with non-distinct knots and without convergence are reported.

- U3. Reasons for ineligibility (mutually exclusive, in this order): specification window not defined; no arterial reading in the specification window; one arterial reading only; gaps in R1 (U_R1 > 0); full coverage but a monitoring period under 60 minutes.
- U4. Case duration: the length of the specification window (plan section 2). Longest interval between arterial readings: the largest difference between adjacent arterial values (one value per minute) within the specification window.
- U5. Longest gap after masking (stratification of section 4): the largest of the time from the start of the period to the first retained reading, the times between adjacent retained readings, and the time from the last retained reading to the end; for replicates without a retained reading, the length of the monitoring period. The stratification uses S2 only and is reported at 5- and 15-minute limits.
- U6. Median and IQR of H − Href: across cases, each case first averaged over its replicates; |H − Href| likewise (for each case, the mean of |H − Href| over its replicates).
- U7. Sub-scenarios of S1 and S3 are reported separately: S1 every 3 and every 5 minutes; S3 with G = 5, 10 and 20, each averaged over its replicates.
- U8. Monte Carlo standard error: the plan asks for it only for the primary measure; the summary table gives it, by the same formula, for "reference-flagged → not flagged regardless" in every scenario and at every limit.
- U9. Transition tables and the "difference in the error rate among determinate classifications" in M3: point estimates only, without intervals; the former is descriptive, and the direction of the latter has no guarantee by construction (presentation commitment, section 4).
- U10. ≥15 sensitivity analysis: the plan asks only for the primary measure of S2, M3 and the transition table; "reference-unflagged → flagged" and the indeterminate proportion at the 5-minute limit are also given.
- U11. A bootstrap interval collapsed to one point (for example, no such event observed, [0, 0]) is not reported as an interval, following section 2, item 3 of the presentation commitment; it is marked —† with a note.

- U12. Reproduction of Panel B: against Module M item 4 of the registered analysis, in the version after the correction (`output_safe/U42/J1/output_safe/U29_results_d3fix.md`, cells shown as <11 checked as 1–10) and cell by cell against the exact-count version `manuscript/_supp_parts/U29_results_exact.md` (the version before the correction; the full-resolution rows are not affected by it). 24 rows were checked: in each cohort, "all / arterial line / other" at the 5-minute limit and "arterial line" at the 15-minute limit (f_spec_15_full), each with a >15 and a ≥15 row. "All" and "other" at the 15-minute limit were not reported in the registered output and were not checked.
- U13. The monotonicity check uses both the >15 and the ≥15 bound. Panel B has the same counts, reported but not used as a stop condition.

##### *B. Choices that affect only the implementation*

- U14. Vectorized S4, `u44_S4_v`: during the development-set check, the synthetic smoke test three times met internal errors of the local R in the loop over starts of `u44_S4` (one `[.data.table` call per start), each time at a different place, and synthetic test 23 met one more in the original function. A vectorized version with byte-identical results was added (test 23; in the development-set check r2, `res_S4.csv` compared with U44a2), the pipeline uses it, and `u44_S4` was not changed, as in commit 68522d7.
- U15. Batches of S4: as in the other scenarios, 50 reference-flagged cases per batch, in the order of the case identifiers.
- U16. The development-set check reads only the patient identifiers of the study cohorts, not their readings (donors and the development set must exclude study-cohort patients, as in U44a2); the case pool and the development set are read exactly as in U44a2.
- U17. The two formal runs each read the case pool, with separate caches. The second started after the first had read the three study cohorts and the case pool (`output_safe/U44_runs/run1/.pool_done`).

- U18. Numbers of resamples (non-distinct knots and non-convergence in the reweighting row) are not case counts and are not shown as <11; case and replicate counts are suppressed as usual in the output_safe version.
- U19. Report files: the first line of each run's `U44_results.md` names the run, and the comparison starts at the second line. The formal file is assembled by `R/U44_finalize.R` from the text of the first run, with section 13 (run record) and section 14 (comparison of the two runs).

#### A14. Summary of AI-assisted tool use

Generative AI tools were used solely as assistive tools under author oversight for script support, table and figure preparation, and language editing, as declared in the manuscript.
